# Genetic Interaction with Cardiometabolic Risk Factors Implicates Neurovascular Pathways in Alzheimer’s Disease

**DOI:** 10.64898/2026.12.22.26371249

**Authors:** Annie J. Lee, Minghua Liu, Elanur Yilmaz, Tamil I. Gunasekaran, Dolly Reyes-Dumeyer, Philip L De Jager, David A. Bennett, Julie A. Schneider, Vilas Menon, Timothy J. Hohman, Logan C. Dumitrescu, Jesse Mez, Rafael A. Lantigua, Martin Medrano, Diones Rivera, Walter A. Kukull, Jose D. Gutierrez, Sarah E. Tom, Tatjana Rundek, The Health and Aging Brain Study (HABS-HD) Study Team, the Alzheimer’s Disease Neuroimaging Initiative (ADNI), the Alzheimer’s Disease Sequencing Project-Phenotype Harmonization Consortium (ADSP-PHC), Adam M. Brickman, Caghan Kizil, Richard Mayeux, Badri N. Vardarajan

## Abstract

Cardiovascular and cerebrovascular risk factors (CVRFs) contribute to Alzheimer’s disease (AD), but the underlying genetic factors and pathways remain unclear. Genome-wide gene by CVRF score interaction analysis for AD in 28,591 non-Hispanic White, African American and Hispanic individuals (13,088 AD cases and 15,503 controls) prioritized *CALM3*, *POMP*, *COL4A2* and *CALD1*. *COL4A2* and *CALD1* variants interacting with the CVRF score for AD were also associated with their expression in brain. *CALM3* expression was decreased in participants with acute infarcts. Higher *POMP* expression was associated with lower odds of pathological AD and mediated infarct associations with lower AD pathology. Higher *COL4A2* expression, including in vascular cells and astrocytes, was associated with acute infarcts. *CALD1* expression was associated with infarcts, particularly in individuals without pathological AD, and mediated infarct associations with amyloid-β and tau pathology. These findings implicate calcium signaling, proteostasis, vascular basement membrane organization and cytoskeletal remodeling in vascular contributions to AD.

## INTRODUCTION

Alzheimer’s disease (AD) is a multifactorial neurodegenerative disorder characterized by the accumulation of amyloid-β plaques and neurofibrillary tangles. Up to 70% of individuals with AD also have cerebrovascular pathology, including cerebral infarcts^1,2^. These mixed pathologies lower the threshold for clinical dementia, advance age at onset of disease^3^, and contribute to substantial heterogeneity in disease presentation. Amyloid-β deposited in cerebral vessel walls, as in cerebral amyloid angiopathy, impairs cerebral blood flow and is present in most individuals with AD^4^. With aging, cardiovascular and cerebrovascular risk factors (CVRFs) further contribute to vascular injury through inflammation, endothelial dysfunction and arterial stiffening in the brain^5^. Atherosclerosis and arteriolosclerosis of intracerebral vessels reduce blood flow and lead to microinfarcts, including in the hippocampus, that contribute to cognitive decline^6,7^.

The association between CVRFs, including hypertension^8^, diabetes^9^, heart disease^10^, and obesity^11^ and clinical diagnosis of AD is well established, and CVRFs are among the leading modifiable risk factors for dementia^12^. However, direct mechanistic evidence linking these factors to cerebrovascular pathology in AD remains limited. Each of these factors can compromise the blood-brain barrier (BBB) and gliovascular unit^13^, and arterial pulsation and flow are needed for perivascular clearance of molecules, including amyloid-β^14,15^. Cerebrovascular disease has therefore been proposed to contribute to AD by disrupting the amyloid-β pathway as well as by causing neurodegeneration^16^. Moreover, the reported effects of CVRFs on AD have been heterogeneous, with increased risk in some studies^17^ and apparent protection in others^18^, and their associations with amyloid plaque and neurofibrillary tangle burden have also been inconsistent^8,19^. Recent imaging and biomarker studies implicate cerebrovascular injury as an intermediate between vascular risk and AD pathology^20,21^, although the underlying molecular mechanisms are unknown. This heterogeneity may partly reflect previously unrecognized interactions between genetic variants and CVRFs that promote cerebrovascular pathology in the AD brain and contribute to disease pathogenesis.

Genetic studies increasingly implicate AD risk pathways that intersect with vascular biology, including lipid metabolism, immune response, intracellular trafficking, and BBB function. Many of the 75 known AD risk loci**^22^** are expressed in brain vascular cells**^23^**, and several, including *APOE, ABCA7, SORL1, PICALM,* and *CLU*, have also been associated with cerebrovascular phenotypes such as cerebral infarcts, white matter hyperintensities, and cerebral amyloid angiopathy^24^. In addition, genetic evidence supports pleiotropic relationships between AD and CVRFs involving inflammation, dyslipidemia, metabolic dysfunction, and BBB disruption**^25^**. Interactions between ***APOE*** and vascular risk factors on dementia risk have also been reported**^26^**. However, most genome-wide association studies have focused on marginal genetic effects, and few have examined interactions with CVRFs at the genome-wide level**^27^**. Consequently, the mechanisms through which vascular risk modifies genetic susceptibility to AD remain poorly understood.

Previously, we performed genome-wide gene by CVRF interaction analyses for AD and identified *FMNL2* as a vascular-interacting gene associated with clinical diagnosis of AD^27^. *FMNL2* was expressed in astrocytes and regulated astroglial endfeet interactions with blood vessels, and loss of *FMNL2* function increased amyloid-β deposition, consistent with impaired amyloid-β clearance^27^. Our recent work further demonstrated that astrocyte-derived fibronectin mediates APOE4-associated BBB dysfunction by disrupting gliovascular signaling^13^. Together, these studies motivate examination of additional genes involved in cellular responses at the gliovascular interface. We hypothesized that vascular risk promotes cerebrovascular injury that alters gene expression within the neurovascular unit, thereby influencing neurodegenerative processes. However, it remains unclear whether other genes interact with vascular risk to influence AD, and through which molecular pathways.

In this study, we investigated whether genes whose associations with AD vary with CVRFs also show molecular relationships with cerebrovascular injury and AD neuropathology. We focused on cerebral infarcts, a common and well-characterized neuropathologic form of cerebrovascular injury^16^, which may promote AD pathology by impairing amyloid-β clearance and triggering neuroinflammation. Following genome-wide gene by CVRF interaction analyses, we characterized prioritized genes using bulk and single-nucleus transcriptomics, proteomics, and detailed infarct phenotyping. This approach identified candidate pathways involving cytoskeletal remodeling, vascular basement membrane organization, proteostasis, and calcium signaling.

## RESULTS

### Genetic Analyses

Genome-wide genotype data were available for 28,591 individuals (13,088 AD patients and 15,503 controls), including 20,179 non-Hispanic White, 3,823 African American, and 4,589 Hispanic (4,075 Caribbean Hispanic and 514 Mexican American) individuals (**Table 1**; **Fig. 1**), more than doubling the sample size of our prior study^27^. Across cohorts, individuals were predominantly women and had a high frequency of hypertension, while stroke was less frequent than hypertension, diabetes or heart disease (**Table 1**). Hypertension, diabetes, heart disease, stroke and BMI were modestly correlated (r=-0.11 to 0.26; **Supplementary Fig. 1**). To capture their combined burden, we performed principal component analysis (PCA) of these five factors within each cohort and used the first principal component, which explained 24.7%-56.2% of the variance, as the composite CVRF score (**Supplementary Table 1**; **Supplementary Fig. 2**).

**Fig. 1.**
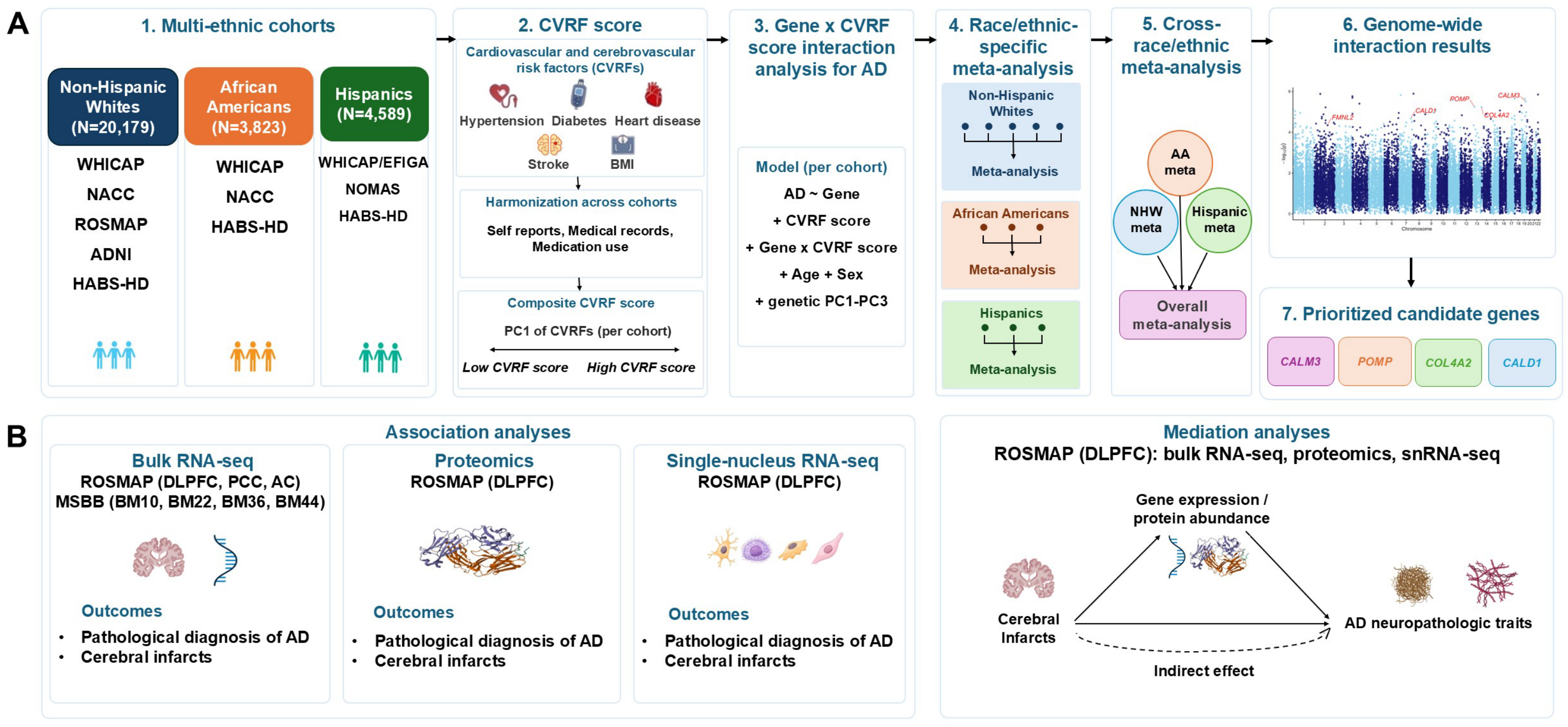
Study design and analysis workflow. **(A)** Genome-wide gene by CVRF score interaction analysis of clinical diagnosis of Alzheimer’s disease. A CVRF score was tested for interaction with each gene in each cohort, followed by race/ethnic-specific and cross-race/ethnic meta-analyses. Four candidate genes (*CALM3*, *POMP*, *COL4A2* and *CALD1*) were prioritized. **(B)** Association analyses of candidate gene expression and protein abundance with pathological diagnosis of AD and cerebral infarcts, and mediation analyses testing whether gene expression or protein abundance mediated associations between cerebral infarcts and AD neuropathologic traits. *AA*, African American; *NHW*, non-Hispanic White.

**Table 1.**
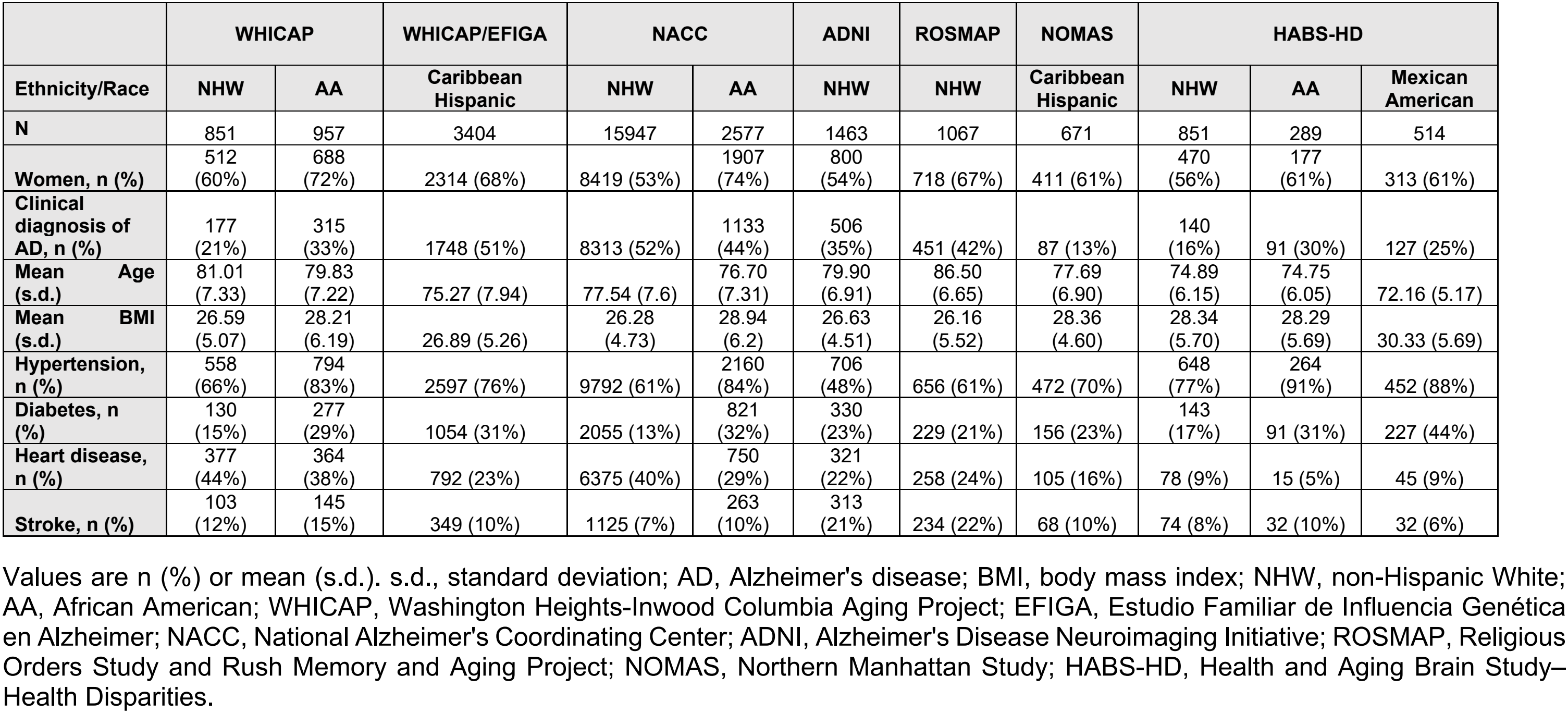
Participant characteristics of the study cohorts. Values are n (%) or mean (s.d.). s.d., standard deviation; AD, Alzheimer’s disease; BMI, body mass index; NHW, non-Hispanic White; AA, African American; WHICAP, Washington Heights-Inwood Columbia Aging Project; EFIGA, Estudio Familiar de Influencia Genética en Alzheimer; NACC, National Alzheimer’s Coordinating Center; ADNI, Alzheimer’s Disease Neuroimaging Initiative; ROSMAP, Religious Orders Study and Rush Memory and Aging Project; NOMAS, Northern Manhattan Study; HABS-HD, Health and Aging Brain Study–Health Disparities.

Genome-wide gene by CVRF score interaction analysis of clinical diagnosis of AD using the adaptive gene-environment interaction test^28^ identified 3,571 genes at FDR-adjusted p-value (p_FDR_) < 0.05 (**Supplementary Table 2**), including calmodulin 3 (*CALM3*) (p = 3.09 × 10^−6^, p_FDR_ =0.007), proteasome maturation protein (*POMP*) (p= 5.63 × 10^−6^, p_FDR_ = 0.010), collagen type IV alpha 2 chain (*COL4A2*) (p= 5.82 × 10^−6^, p_FDR_ =0.010), and caldesmon 1 (*CALD1*) (p=2.12 × 10^−5^, p_FDR_=0.013) (**Table 2**). Formin-like protein 2 (*FMNL2*) also showed a significant interaction (p=4.54 × 10^−5^, p_FDR_=0.014) (**Fig. 2A**), consistent with our prior findings in a subset of the present participants^27^. Genomic inflation was modest in most cohorts (**Supplementary Fig. 3**). Race/ethnic-specific meta-analyses suggested heterogeneity. For example, the AD susceptibility gene IQ motif containing K (*IQCK*)^29^ was among the strongest Hispanic-specific signals (p=2.92 × 10^−4^).

**Fig. 2.**
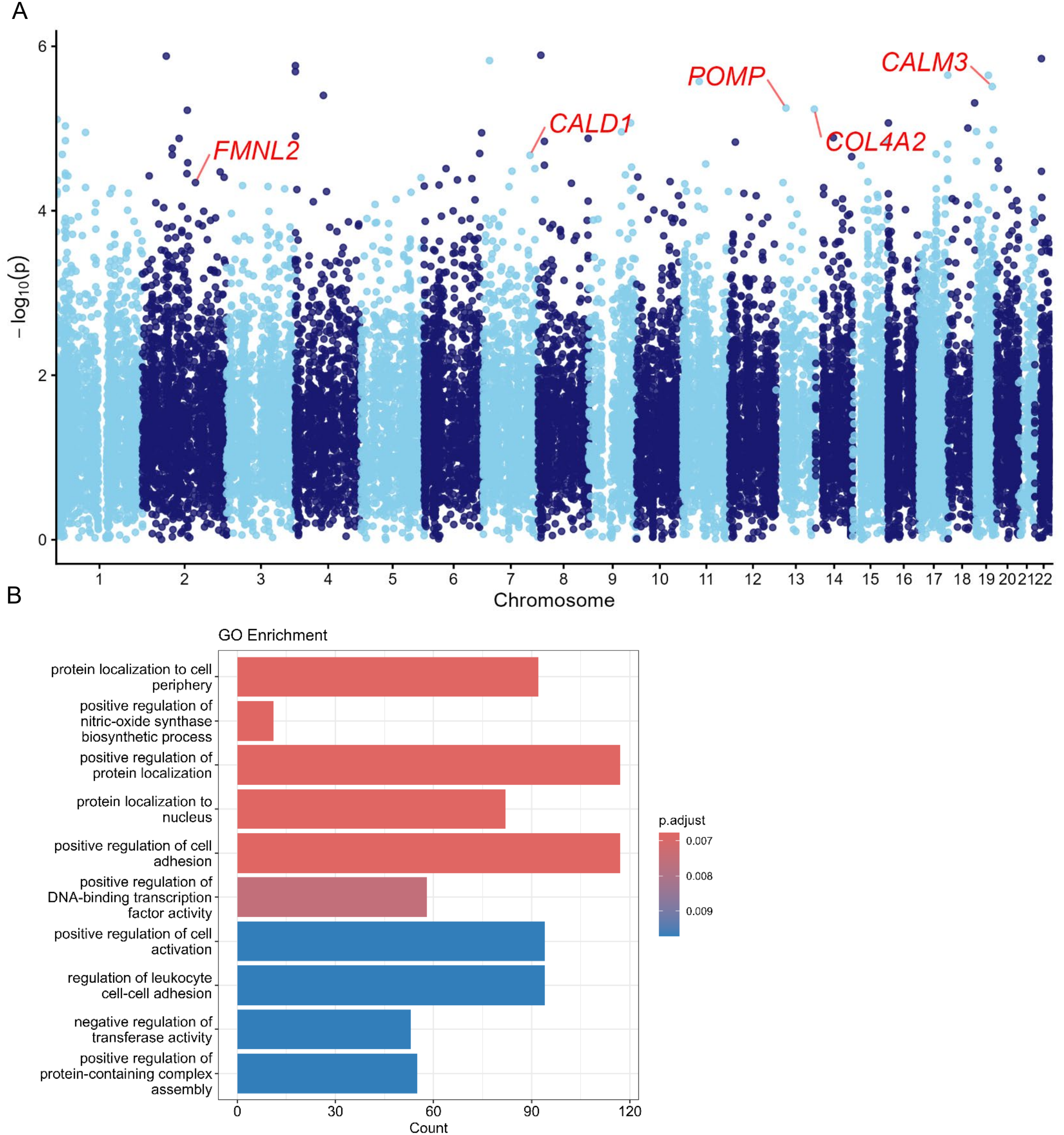
Genome-wide gene by CVRF score interaction analysis of clinical diagnosis of Alzheimer’s disease. **(A)** Manhattan plot of the cross-race/ethnic meta-analysis. Candidate genes prioritized for multi-omics characterization and the previously reported *FMNL2* are labeled. **(B)** GO biological process terms enriched among genes with significant interactions (FDR < 0.05).

**Table 2.** Gene by CVRF score interaction p-values for clinical diagnosis of AD for top-ranked and candidate genes. The table includes the 11 genes with the smallest overall META p-values, the candidate gene *CALD1* and the previously reported gene *FMNL2,* ordered by overall META p-value. Cohort columns show cohort-specific gene by CVRF score interaction p-values. META, sample size-weighted meta-analysis p-value within each race/ethnic group. Overall META, sample size-weighted meta-analysis p-value across the three race/ethnic groups. Hispanic participants included Caribbean Hispanic (WHICAP, EFIGA and NOMAS) and Mexican American (HABS-HD) individuals. FDR, Benjamini–Hochberg FDR-adjusted overall META p-value.

|  |  | **Non-Hispanic Whites** |  |  |  |  |  | **African Americans** |  |  |  | **Hispanics** |  |  |  | **Overall** |  |
| **Gene** | **Chr** | **WHICAP** | **NACC** | **ADNI** | **ROSMAP** | **HABS-HD** | **META** | **WHICAP** | **NACC** | **HABS-HD** | **META** | **WHICAP/EFIGA** | **NOMAS** | **HABS-HD** | **META** | **META** | **FDR** |
|---|---|---|---|---|---|---|---|---|---|---|---|---|---|---|---|---|---|
| DEFA8P | 8 | 0.054 | 0.003 | 0.191 | 0.453 | 0.526 | 2.01 × 10<sup>-4</sup> | 0.024 | 0.089 | 0.184 | 0.004 | 0.259 | 0.478 | 0.144 | 0.097 | 1.28 × 10<sup>-6</sup> | 0.006 |
| WDR92 | 2 | 0.540 | 1.16 × 10<sup>-4</sup> | 0.211 | 0.117 | 0.383 | 9.47 × 10<sup>-6</sup> | 0.955 | 0.181 | 0.285 | 0.155 | 0.288 | 0.418 | 0.324 | 0.129 | 1.32 × 10<sup>-6</sup> | 0.006 |
| DGCR5 | 22 | 0.853 | 0.009 | 0.552 | 0.336 | 0.587 | 0.004 | 0.620 | 7.40×10<sup>-5</sup> | 0.471 | 2.16 × 10<sup>-4</sup> | 0.144 | 0.005 | 0.438 | 0.008 | 1.41 × 10<sup>-6</sup> | 0.006 |
| PRPS1L1 | 7 | 0.080 | 2.80 × 10<sup>-4</sup> | 0.199 | 0.610 | 0.970 | 4.90 × 10<sup>-5</sup> | 0.031 | 0.183 | 0.221 | 0.012 | 0.408 | 0.473 | 0.475 | 0.226 | 1.49 × 10<sup>-6</sup> | 0.006 |
| ZNF732 | 4 | 0.721 | 0.006 | 0.695 | 0.539 | 0.113 | 0.002 | 0.017 | 0.048 | 0.136 | 0.001 | 0.022 | 0.434 | 0.245 | 0.006 | 1.72 × 10<sup>-6</sup> | 0.006 |
| ZNF876P | 4 | 0.446 | 0.006 | 0.605 | 0.661 | 0.114 | 0.002 | 0.024 | 0.023 | 0.213 | 8.41 × 10<sup>-4</sup> | 0.024 | 0.532 | 0.593 | 0.017 | 2.03 × 10<sup>-6</sup> | 0.006 |
| KRTDAP | 19 | 0.292 | 0.004 | 0.574 | 0.125 | 0.011 | 1.52 × 10<sup>-4</sup> | 0.671 | 0.166 | 0.078 | 0.067 | 0.046 | 0.707 | 0.267 | 0.029 | 2.25 × 10<sup>-6</sup> | 0.006 |
| CALM3 | 19 | 0.058 | 0.006 | 0.833 | 0.165 | 0.044 | 2.71 × 10<sup>-4</sup> | 0.400 | 0.013 | 0.397 | 0.007 | 0.197 | 0.286 | 0.819 | 0.111 | 3.09 × 10<sup>-6</sup> | 0.007 |
| BMP3 | 4 | 0.103 | 0.022 | 0.095 | 0.279 | 0.832 | 0.002 | 0.047 | 0.759 | 0.287 | 0.124 | 0.003 | 0.149 | 0.102 | 3.59 × 10<sup>-4</sup> | 3.96 × 10<sup>-6</sup> | 0.008 |
| POMP | 13 | 0.306 | 9.30 × 10<sup>-4</sup> | 0.737 | 0.199 | 0.481 | 2.29 × 10<sup>-4</sup> | 0.281 | 0.256 | 0.122 | 0.058 | 0.159 | 0.974 | 0.080 | 0.064 | 5.63 × 10<sup>-6</sup> | 0.010 |
| COL4A2 | 13 | 0.273 | 0.015 | 0.006 | 0.020 | 0.535 | 1.55 × 10<sup>-4</sup> | 0.016 | 0.523 | 0.288 | 0.043 | 0.465 | 0.088 | 0.697 | 0.145 | 5.82 × 10<sup>-6</sup> | 0.010 |
| CALD1 | 7 | 0.061 | 0.007 | 0.346 | 0.359 | 0.804 | 0.001 | 0.449 | 0.091 | 0.576 | 0.055 | 0.097 | 0.718 | 0.191 | 0.044 | 2.12 × 10<sup>-5</sup> | 0.013 |
| FMNL2 | 2 | 0.053 | 0.028 | 0.777 | 0.004 | 0.491 | 0.001 | 0.244 | 0.724 | 0.539 | 0.298 | 0.036 | 0.657 | 0.252 | 0.016 | 4.54 × 10<sup>-5</sup> | 0.014 |

Multiple genes exhibited comparable statistical support, therefore we prioritized candidates by integrating (i) the strength of gene by CVRF score interaction signals, (ii) evidence of gene dysregulation and vascular enrichment across four independent human and zebrafish brain transcriptomic datasets**^13,30^** and (iii) cell-type specificity derived from single-cell and single-nucleus RNA sequencing (RNA-seq) data. Genes showing consistent evidence across datasets, enrichment in vascular and gliovascular cell populations and differential expression in AD brain tissue were prioritized, whereas broadly expressed genes were penalized (**Methods**). *CALM3, POMP, COL4A2,* and *CALD1* were selected for multi-omics characterization.

Gene by individual CVRF component interactions varied across components (**Supplementary Table 3**). *COL4A2* interacted with all components (all p < 0.05), whereas *CALD1* and *CALM3* interacted mainly with hypertension, heart disease, and diabetes. CVRF-interacting genes were enriched in protein localization, cell adhesion, transcriptional regulation and immune pathways, with *CALM3* mapping to phosphorylation-related signaling, *COL4A2* to extracellular matrix pathways, and *CALD1* to actin filament organization (**Supplementary Table 4**; **Fig. 2B**). Eight *COL4A2* variants with nominal SNP by CVRF score interactions were also cis-eQTLs in ROSMAP DLPFC; at each, the allele increasing *COL4A2* expression strengthened the association between CVRF score and AD. Similarly, at a *CALD1* variant rs7794696, the allele increasing *CALD1* expression strengthened this association (**Supplementary Table 5**).

### Transcriptomic and Proteomic Associations with Pathological AD

To investigate whether the prioritized genes were dysregulated in AD brain, we examined associations between their expression and pathological diagnosis of AD in multi-region bulk RNA-seq data from ROSMAP and Mount Sinai Brain Bank (**Supplementary Table 6**; **Fig. 3A**). Higher expression was associated with lower odds of pathological diagnosis of AD for *CALM3* in the anterior caudate (AC; OR=0.52, p_FDR_ =0.021), for *POMP* in the dorsolateral prefrontal cortex (DLPFC; OR=0.51, p_FDR_=0.011), posterior cingulate cortex (PCC; OR=0.22, p_FDR_=0.003), AC (OR=0.25, p_FDR_=0.017), and frontal pole (OR=0.01, p_FDR_=0.004), and for *COL4A2* in the PCC (OR=0.59, p_FDR_ =0.003) and AC (OR=0.63, p_FDR_ =0.003). Higher *CALD1* expression was nominally associated with increased odds in the DLPFC (OR=1.43, p=0.049, p_FDR_ =0.147), whereas *CALD1* protein abundance in the DLPFC was associated with lower odds (OR=0.97, p=0.020); *POMP* and *COL4A2* protein abundance were not significantly associated (**Supplementary Table 6**; **Fig. 3A**).

**Fig. 3.**
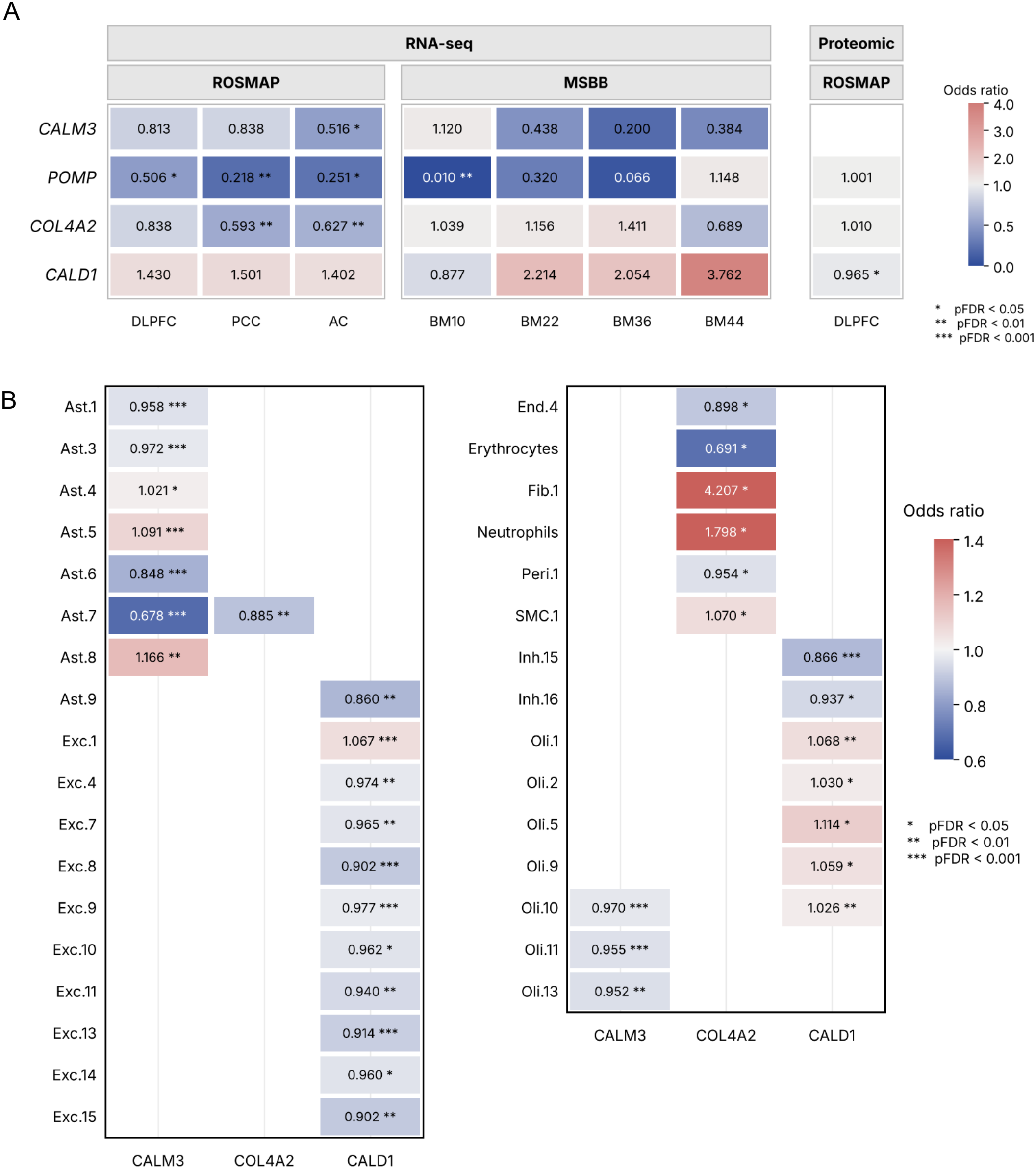
Transcriptomic, proteomic, and cell type-specific associations of prioritized genes with pathological diagnosis of Alzheimer’s disease. (A) Associations of candidate gene expression with pathological diagnosis of AD in bulk RNA-sequencing data from ROSMAP (DLPFC, PCC, AC) and the MSBB (BM10, BM22, BM36, BM44) and in ROSMAP DLPFC proteomic data. (B) Associations in ROSMAP DLPFC single-nucleus RNA-sequencing data across cell-type subpopulations. *DLPFC*, dorsolateral prefrontal cortex; *PCC*, posterior cingulate cortex; *AC*, anterior caudate; *BM10*, frontal pole; *BM22*, superior temporal gyrus; *BM36*, parahippocampal gyrus; *BM44*, inferior frontal gyrus.

To identify the cell types underlying the bulk tissue associations, we examined single-nucleus RNA-seq data from the ROSMAP DLPFC (**Supplementary Table 7**; **Fig. 3B**). *CALM3* expression was lower in astrocytes and oligodendrocytes in pathological diagnosis of AD, *COL4A2* associations were largely restricted to endothelial, perivascular, and smooth muscle cells, and *CALD1* showed the most widespread associations, spanning neuronal and glial populations, with higher expression in oligodendrocytes. In human and zebrafish single-cell data^13,31^, *CALD1/cald1a* was prominently expressed in endothelial cells and pericytes, with additional expression in oligodendrocyte-lineage cells in human brain (**Supplementary Fig. 4A**); this pattern was largely preserved in human AD and in zebrafish after amyloid-β42 exposure (**Supplementary Fig. 4B**).

### Cerebrovascular Associations

To determine whether the prioritized genes were associated with cerebrovascular pathology, we tested associations between their DLPFC expression and neuropathologically defined cerebral infarcts in ROSMAP^32,33^ (**Supplementary Table 8**). Higher *COL4A2* expression showed the most consistent associations with increased odds of acute infarcts (OR=2.06-3.84, p_FDR_ ≤ 0.003). Because infarcts frequently co-occur with AD pathology, we repeated analyses in individuals without pathological diagnosis of AD. Most *COL4A2* associations remained nominally significant, and the association with gross acute subcortical infarcts remained significant after FDR correction (OR=4.93, p_FDR_=0.019) (**Fig. 4A**). These findings suggest that *COL4A2* associations with infarcts are not explained solely by coexisting AD pathology and are consistent with the established role of *COL4A2* in cerebrovascular integrity^34,35^. Higher *CALD1* expression was nominally associated with increased odds of acute and gross chronic infarcts (OR=1.45-3.88, p=0.007-0.047), with markedly stronger associations in individuals without pathological AD (OR=2.33-11.89, p_FDR_ =0.002-0.049). In contrast, among individuals without pathological AD, higher *CALM3* expression was associated with lower odds of gross acute infarcts (OR=0.14-0.16, p_FDR_=0.019-0.039). At the cell-type level (**Supplementary Table 9; Fig. 4B-C**), higher *COL4A2* expression in endothelial cells was associated with increased odds of acute infarcts (OR=1.31-1.49) but decreased odds of chronic infarcts (OR=0.68-0.88), and higher *COL4A2* expression in astrocytes was predominantly associated with increased odds of acute and subacute infarcts. Higher *CALD1* expression in vascular cells was predominantly associated with decreased odds of chronic infarcts (OR=0.50-0.77), whereas *CALD1* associations were predominantly positive for chronic infarcts in oligodendrocytes and predominantly inverse in inhibitory neurons. *CALM3* associations varied in direction across astrocyte and oligodendrocyte subclusters.

**Fig. 4.**
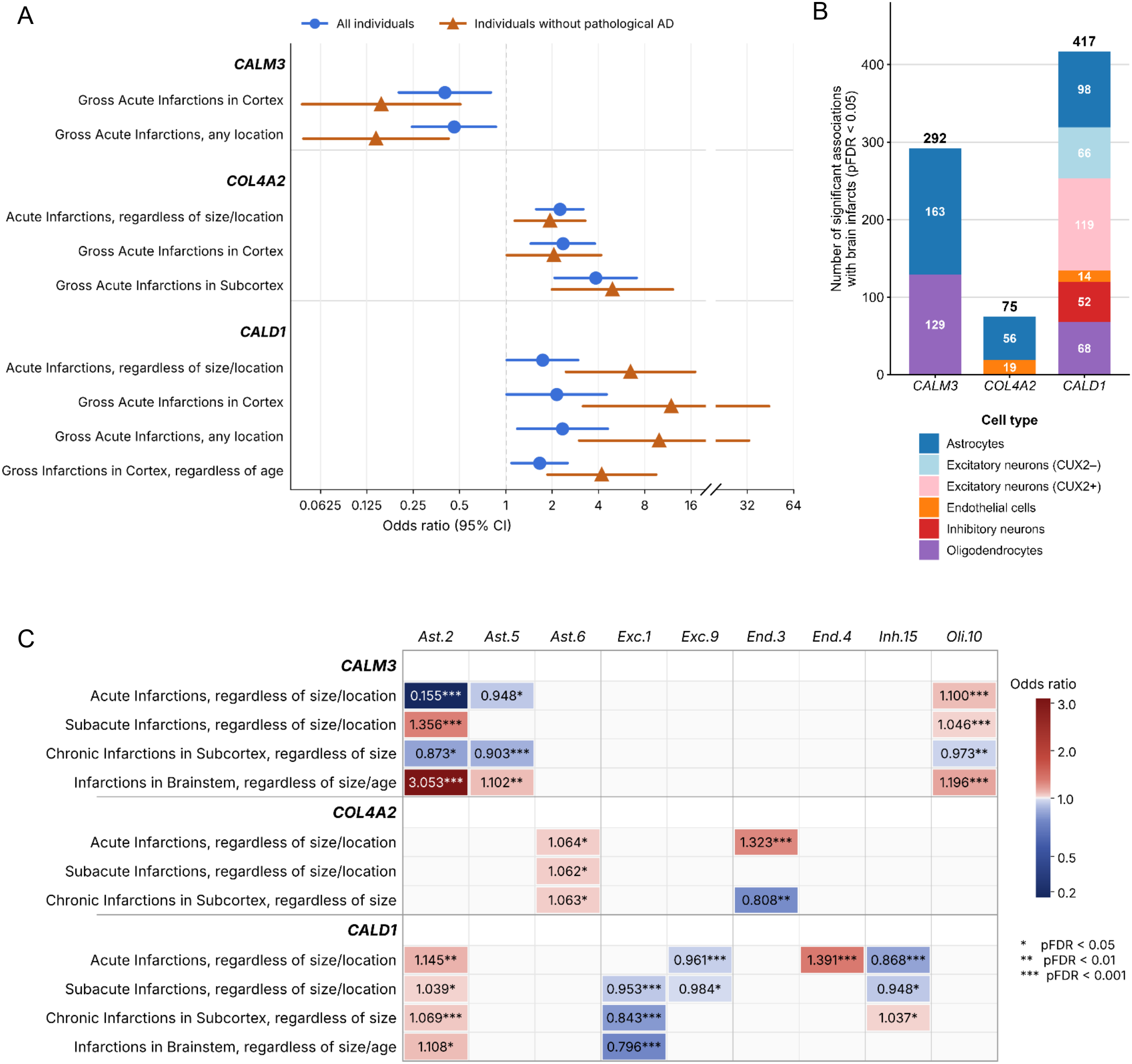
Associations of candidate gene expression with cerebral infarcts in bulk and single-nucleus transcriptomic data. **(A)** Associations of candidate gene expression with infarct measures in ROSMAP bulk RNA-sequencing data in all individuals and individuals without pathological diagnosis of AD. Selected associations are shown. **(B)** Number of significant cell type-specific associations in the ROSMAP DLPFC. **(C)** Selected cell type-specific associations in the ROSMAP DLPFC. *Ast*., astrocyte; *Exc*., excitatory neuron; *End*., endothelial cell; *Inh*., inhibitory neuron; *Oli*., oligodendrocyte.

### Mediation of Associations between Infarcts and AD Neuropathology

To determine whether candidate gene expression mediates associations between cerebral infarcts and AD neuropathology, we tested bulk and cell type-specific gene expression or protein abundance as a mediator between each infarct phenotype and AD neuropathologic traits, including pathological diagnosis of AD, amyloid-β and paired helical filament tau (PHFtau) tangle burden, and global AD pathology burden (bulk and protein models only). Models with the reverse ordering were also evaluated (**Methods**). *CALD1* expression nominally mediated the associations of gross chronic and gross cortical infarcts with greater amyloid-β burden (average causal mediation effect (ACME) p=0.030 and 0.022, respectively) and global AD pathology burden (both p=0.048), and of gross cortical infarcts with greater PHFtau tangle burden (*p*=0.038) (**Supplementary Table 10**; **Supplementary Fig. 5**). Models with the reverse ordering, in which amyloid-β or PHFtau tangle burden was the predictor and these infarcts the outcome, were also nominally significant (ACME p=0.030-0.040). *POMP* showed mediation in the opposite direction. Acute subcortical infarcts were associated with higher *POMP* expression, and higher *POMP* expression with lower amyloid-β, PHFtau tangle and global AD pathology burden and lower odds of pathological diagnosis of AD (ACME p=0.032-0.040). Conversely, greater amyloid-β and PHFtau tangle burden were associated with lower *POMP* expression, which mediated their associations with greater global AD pathology burden (ACME p=0.002 and 0.006, respectively).

In cell type-specific models, mediation signals for *CALD1* were observed most frequently in inhibitory neuron and oligodendrocyte subclusters and in astrocyte (Ast.1 and Ast.5) and endothelial (End.3) subclusters (**Supplementary Table 11**). *CALM3* also showed frequent mediation signals in astrocyte and oligodendrocyte subclusters, whereas signals for *COL4A2* were infrequent. Mediation by protein abundance did not reach nominal significance for any candidate gene (**Supplementary Table 12**).

## DISCUSSION

Cerebrovascular disease and its risk factors frequently co-occur with dementia and a clinical diagnosis of AD^1,2^, but the genetic factors that modify the relationship between vascular risk and AD remain unclear. In a genome-wide gene by CVRF score interaction analysis of 28,591 non-Hispanic White, African American and Hispanic individuals, we found that *CALM3*, *POMP*, *COL4A2* and *CALD1* interacted with the CVRF score in association with AD. At variants showing nominal SNP by CVRF score interactions, alleles associated with higher *COL4A2* and *CALD1* expression strengthened the association between the CVRF score and AD. In postmortem brain, higher *COL4A2* expression was associated with acute infarcts, and in individuals without pathological AD, higher *CALD1* expression was associated with higher odds of infarcts and higher *CALM3* expression with lower odds. In single-nucleus data, *COL4A2* expression in endothelial cells and astrocytes was associated with acute infarcts, and *CALD1* expression was associated with infarcts in oligodendrocytes and inhibitory neurons. *CALD1* expression also nominally mediated associations between infarcts and AD pathology, whereas higher *POMP* expression was associated with lower odds of pathological AD in multiple brain regions. These findings implicate neurovascular pathways in the relationship between vascular risk and AD. We also observed the interaction between *FMNL2* and the CVRF score reported in our previous study, which included a subset of these participants^27^, and a nominal interaction with *IQCK*, a known AD susceptibility locus also associated with obesity^29^, in Hispanic participants.

A central finding of this study is *CALD1*, whose expression was associated with both infarcts and AD pathology. *CALD1* encodes caldesmon, an actin-binding protein that regulates actomyosin contraction in vascular smooth muscle and actin cytoskeletal dynamics in non-muscle cells^36^. Higher *CALD1* expression was associated with infarcts in individuals without pathological AD, and *CALD1* expression nominally mediated associations between infarcts and AD pathology. Vascular dysfunction may impair perivascular clearance of amyloid-β^14,15^, and amyloid-β may in turn damage the vessel wall, as in cerebral amyloid angiopathy^4^. In single-nucleus data, *CALD1*-mediated signals were also observed in astrocyte and endothelial subpopulations, placing *CALD1*-associated cytoskeletal remodeling at the interface between vascular and glial responses. Its associations in astrocytes and endothelial cells raise the possibility that altered cellular architecture accompanies changes in gliovascular support. Whether these changes promote tissue injury or represent an adaptive response remains unresolved. The evolutionarily shared cellular distribution of *CALD1* across human and zebrafish datasets supports conservation of its expression pattern and provides a rationale for testing its vascular functions experimentally. These findings extend our prior study, in which altered expression of *FMNL2*, another actin regulator, disrupted astrocyte–vascular interactions and reduced amyloid-β clearance^27^, and raise the possibility that actin cytoskeletal regulation in neurovascular cells contributes to the interaction between vascular injury and AD pathology^37^. Nominal associations of *CALD1* transcript and protein with pathological AD were in opposite directions, and mediation was not observed at the protein level, which may reflect post-transcriptional regulation^38^.

*COL4A2*, which encodes the α2 chain of type IV collagen, showed a predominantly vascular profile. Its expression was most strongly associated with acute infarcts, but it did not mediate associations between infarcts and AD pathology. In contrast, higher *COL4A2* expression was associated with lower odds of pathological AD in the posterior cingulate cortex and anterior caudate, suggesting distinct relationships with vascular injury and AD pathology. *COL4A2* has an established role in vascular basement membrane integrity and cerebral small vessel disease^34,35,39^. The association between higher *COL4A2* expression and infarcts places vascular basement membrane remodeling alongside the cytoskeletal responses implicated by *CALD1*. Increased *COL4A2* expression could reflect an attempt to restore vascular integrity, maladaptive matrix accumulation, or both. Distinguishing these possibilities will require examination of collagen deposition, basement membrane organization, and vascular function. Our recent studies provide a mechanistic precedent for maladaptive cellular and molecular responses at the gliovascular interface^27,30^. Viewed alongside this work, the present *COL4A2* and *CALD1* findings motivate testing whether matrix remodeling and cytoskeletal responses jointly alter astrocyte–endothelial interactions.

*POMP*, which encodes proteasome maturation protein, a chaperone required for proteasome assembly^40^, was associated with lower odds of pathological AD in multiple brain regions. Acute subcortical infarcts were associated with higher *POMP* expression, whereas amyloid-β and PHFtau tangle burden were associated with lower *POMP* expression, and in both cases higher *POMP* expression was associated with less AD pathology. *POMP* implicates protein quality control as a potential component of the response to cerebrovascular injury. Its expression changes raise the question of whether proteasome assembly supports recovery from injury or becomes insufficient as AD pathology accumulates. *CALM3,* which encodes calmodulin, a calcium signaling regulator implicated in AD^41^, was associated with lower odds of gross acute infarcts in individuals without pathological AD, implicating calcium-dependent cellular responses to vascular injury. Its differing associations across cell populations suggest that its biological significance may depend on cellular context rather than a uniform response throughout the brain. Together, these findings suggest that vascular risk relates to AD through multiple pathways within the neurovascular unit^16,42^.

This study has several strengths. First, it included three race/ethnic groups, which is particularly important in the study of genetics and cerebrovascular disease because the frequency of cerebrovascular disease and CVRFs differs between non-Hispanic White, African American and Hispanic individuals^43,44^, and disease-associated variants within a gene can differ between groups based on linkage disequilibrium structure^45^. Second, compared with our previous study, which used a CVRF score derived from four risk factors^27^, the present study more than doubled the sample size, additionally included Mexican American participants and incorporated stroke into the CVRF score. Third, whereas previous studies of gene-environment interactions in AD have focused on candidate genes^46,47^, we used a genome-wide approach and integrated the genetic findings with bulk transcriptomic, proteomic and single-nucleus brain data. Finally, detailed neuropathologic infarct phenotyping enabled evaluation of associations with infarct subtypes that are often not captured in clinical studies.

Several limitations should also be considered. First, mediation analyses were based on cross-sectional observational data and cannot establish causality or the temporal ordering of effects. Second, transcriptomic and proteomic measurements were obtained from postmortem tissue and may reflect late-stage or compensatory processes. Third, functional validation will be necessary to define the mechanistic roles of *CALD1, COL4A2*, and *POMP* within the neurovascular unit. Fourth, most molecular analyses were performed in dorsolateral prefrontal cortex tissue from predominantly non-Hispanic White participants, whereas genetic discovery also included African American and Hispanic individuals; whether these molecular associations generalize across brain regions and race/ethnic groups requires investigation.

Taken together, genome-wide interaction analysis identified *CALM3*, *POMP*, *COL4A2* and *CALD1* as genes that modify the association between the CVRF score and AD, and their brain expression was associated with cerebral infarcts and AD neuropathology. These findings implicate cytoskeletal remodeling, vascular basement membrane organization, proteostasis and calcium signaling as candidate pathways through which vascular risk contributes to AD. Functional studies of these genes in experimental models will be needed to establish their roles and to evaluate their potential as therapeutic targets.

## METHODS

### Study populations

Participants were drawn from seven cohorts (**Table 1**; **Fig. 1**): the Washington Heights-Inwood Columbia Aging Project (WHICAP)^48^, the Estudio Familiar de Influencia Genetica en Alzheimer (EFIGA)^49^, the National Alzheimer’s Coordinating Center (NACC)^50^, the Religious Orders Study and Rush Memory and Aging Project (ROSMAP)^51^, the Alzheimer’s Disease Neuroimaging Initiative (ADNI)^52^, the Northern Manhattan Study (NOMAS)^53^, and the Health and Aging Brain Study: Health Disparities (HABS-HD)^54^. Participants aged 65 years or older with genome-wide genotypes and complete data on age, sex, hypertension, diabetes, heart disease, stroke, and BMI were included in the analysis. Cohort descriptions and exclusions are provided in the Supplementary Information. Written informed consent was obtained from all participants, and protocols were approved by the institutional review boards of the participating institutions.

### Cardiovascular and cerebrovascular risk factor score

The CVRF score was derived from five risk factors: hypertension, diabetes, heart disease, stroke, and BMI. Risk factors were defined from harmonized self-reported or clinician-reported medical history, clinical measurements and disease-specific medication use^55^. In cohorts with longitudinal follow-up, a condition was considered present if documented at any visit. In cross-sectional cohorts, it was defined at the assessment visit. Hypertension was defined by history, systolic blood pressure ≥ 140 mmHg or diastolic blood pressure ≥ 90 mmHg^56^, or antihypertensive medication use. Diabetes was defined by history of diabetes, hemoglobin A1c (HbA1c) ≥7% where available, or antidiabetic medication use. Heart disease was defined by history of myocardial infarction, coronary heart disease, congestive heart failure, angina or cardiac procedures, or cardiac medication use. Stroke was defined by history of stroke or documented stroke treatment. BMI was calculated from the most recent weight and height and analyzed as a quantitative variable. Medication categories and the rationale for the HbA1c threshold are described in the Supplementary Information. Within each cohort, principal component analysis was applied to the five risk factors using the *PCAmixdata* R package^57^, and the first principal component, representing the largest proportion of shared variance among them, was used as the composite CVRF score^27^.

### AD and cerebral infarct phenotypes

Clinical diagnosis of AD was determined by each cohort using standard criteria (for example, NINCDS-ADRDA^58^ or NIA-AA^59^), as previously described. In longitudinal cohorts, participants diagnosed with AD at any visit were classified as cases, and those without dementia at all visits as controls. Age was defined as age at AD diagnosis for cases and age at last visit for controls. In ROSMAP, pathological diagnosis of AD was defined as intermediate or high likelihood of AD by NIA-Reagan criteria^60^. Global AD pathology burden summarized neuritic plaques, diffuse plaques and neurofibrillary tangles across five regions, and amyloid-β and PHFtau tangle burdens were quantified by immunohistochemistry across eight regions^51^. We used cerebral infarcts as a postmortem measure of cerebrovascular disease. Infarcts were identified at neuropathologic examination blinded to clinical data and classified by size (gross or micro), age (acute, subacute or chronic) and location (cortex, subcortex or brainstem), yielding 45 binary phenotypes^32,33^. Infarct phenotypes with fewer than 10 cases in an analysis sample were excluded from that analysis.

### Genotyping, quality control and imputation

Genotyping, quality control and imputation followed established cohort-specific pipelines^27,52,61^ (Supplementary Information). Variants with call rate <95%, minor allele frequency (MAF) <1% or Hardy-Weinberg equilibrium p < 1 × 10^−6^ (p < 0.001 in ROSMAP) were excluded. Samples with low call rates, sex discordance, excess relatedness or population outlier status were also removed. Genotypes were imputed to the HRC r1.1^62^ (WHICAP, EFIGA and ROSMAP) or TOPMed^63^ (other cohorts) reference panels, and variants with imputation R^2^ > 0.8 (> 0.9 in ADNI) and MAF > 1% were retained.

### Gene and SNP by CVRF score interaction analyses

Within each cohort and race/ethnic group, we tested whether each gene’s association with clinical diagnosis of AD differed by CVRF score using the adaptive gene-environment interaction (aGE) test^28^ with default settings. Models were adjusted for age, sex, and the first three genetic principal components, and genes containing at least two variants with MAF > 1% were tested. Because aGE summarizes the interaction across all variants in a gene into a single p-value, it does not provide an effect estimate or specify the direction of the interaction effect. Results were combined by sample size-weighted Z-score meta-analysis in METAL^64^, first within each race/ethnic group (the Hispanic group comprising Caribbean Hispanic participants from WHICAP, EFIGA and NOMAS and Mexican American participants from HABS-HD) and then across groups, with significance defined as Benjamini–Hochberg false discovery rate (FDR) < 0.05. Genes with significant gene by CVRF score interactions (FDR < 0.05) were tested for over-representation of Gene Ontology biological process using the *clusterProfiler* R package^65^. For variants in prioritized genes, SNP by CVRF score interactions for AD were tested by logistic regression under an additive genetic model, including SNP and CVRF score main effects and adjusting for age, sex and the first three genetic principal components. Cohort-specific results were combined by inverse-variance weighted meta-analysis in METAL^64^. cis-eQTLs were tested in the ROSMAP DLPFC by linear regression of expression on genotype, adjusted for the first three genetic principal components.

### Gene prioritization

We developed an integrative gene prioritization framework to identify candidate genes linking vascular biology to AD. Genes were ranked by a composite prioritization score calculated using an additive framework with three components. The first was cross-dataset support, defined as the number of four transcriptomic datasets in which a gene was differentially expressed or enriched: human brain multiome data from Caribbean Hispanics with high vascular pathology burden^66^, a human brain single-cell atlas^67^, Mayo Clinic single-nucleus RNA sequencing (snRNA-seq) enriched for vascular cell types^30^, and zebrafish brain single-cell sequencing enriching blood-brain-barrier cell types^13^. Concordant signals across zebrafish and human datasets were interpreted as evidence of evolutionary conservation. The second was cell-type specificity, based on expression in vascular and gliovascular cell types, including endothelial cells, pericytes, vascular smooth muscle cells and astrocytes, with a penalty for genes with ubiquitous expression. The third was disease relevance, based on -log10-transformed p-values from the gene by CVRF interaction analyses and from differential expression in AD brain tissue, with additional weight for significant differential expression. Based on this integrative ranking approach, *CALM3*, *POMP*, *COL4A2* and *CALD1* were selected for multi-omic characterization (Supplementary Information).

### Brain transcriptomic and proteomic analyses

ROSMAP bulk RNA-seq data from the DLPFC (n = 1,092), posterior cingulate cortex (n = 661) and anterior caudate (n = 731)^61^ were normalized using the trimmed mean of M-values method (Synapse syn25741873), filtered for low expression (median count <10), log_2_-transformed and residualized on age at death, sex, postmortem interval, study and region-specific technical covariates^51^. Mount Sinai Brain Bank (MSBB) RNA-seq data from the frontal pole (BM10; n = 214), superior temporal gyrus (BM22; n = 191), parahippocampal gyrus (BM36; n = 161) and inferior frontal gyrus (BM44; n = 186)^68^ were residualized on age and sex. Associations of residual expression with pathological AD in each region, and with infarct phenotypes in the DLPFC in all participants and in those without pathological AD, were tested by logistic regression. Cell type-specific associations with pathological AD and infarcts were tested in ROSMAP DLPFC snRNA-seq data from 437 individuals^69^ using logistic regression within each subcluster of each major cell type, adjusted for age and sex. To determine whether the cell type-specific expression of *CALD1* is preserved across species, we examined its expression in human snRNA-seq data (GSE157827; four AD cases and four matched controls; 44,132 nuclei across eight cell types) and zebrafish brain single-cell RNA-seq data (GSE268721; 39,326 cells across 14 cell types)^13,31^, with cell types annotated by canonical markers^13,30^. ROSMAP DLPFC proteomic data from 946 participants (10,030 proteins detected in ≥50% of samples; log_2_-transformed)^70^ were analyzed for associations with pathological AD (n = 946) and infarct phenotypes (n = 850) by logistic regression adjusted for age and sex.

### Mediation analyses

In the ROSMAP DLPFC, we used the *mediation* R package^71^ to test whether bulk gene expression or protein abundance mediated associations between each infarct phenotype and each AD neuropathologic trait (pathological AD, global AD pathology burden, and amyloid-β and PHFtau tangle burden). We also tested two alternative orderings: amyloid-β or PHFtau tangle burden as the exposure, with infarcts or other AD neuropathologic traits as outcomes, and infarcts as mediators between gene expression and AD neuropathologic traits. The average causal mediation effect (ACME) was estimated with 1,000 nonparametric bootstrap resamples, using residualized gene expression and protein abundance. Infarct-to-trait models were also fitted with cell type-specific expression in each snRNA-seq subcluster as the mediator, with pathological AD and amyloid-β and PHFtau tangle burden as outcomes.

## Data availability

Genetic data are available through the National Institute on Aging Genetics of Alzheimer’s Disease Data Storage Site (NIAGADS; https://www.niagads.org). Clinical data are available from the Columbia University Alzheimer’s Disease Research Center Investigator Resources for WHICAP and EFIGA (https://www.neurology.columbia.edu/research/research-programs-and-partners/alzheimers-disease-research-center-adrc/investigators/investigator-resources), the NACC Data Front Door (https://www.naccdata.org/data-front-door/), the ADNI database (adni.loni.usc.edu) for ADNI, the HABS-HD data request process (https://apps.unthsc.edu/itr/) for HABS-HD, the Rush Alzheimer’s Disease Center Research Resource Sharing Hub for ROSMAP (https://www.radc.rush.edu) and the NOMAS data-sharing request process. ROSMAP and MSBB molecular data are available through the AD Knowledge Portal (https://adknowledgeportal.org) and Synapse: processed RNA-seq (syn2580853), normalized and residualized expression data (ROSMAP, syn25741873; MSBB, syn8485027), snRNA-seq (syn53366818) and proteomics (raw data and metadata, syn53420674; processed normalized protein abundance, syn55225561). Public single-cell datasets are available from the Gene Expression Omnibus (GSE157827 and GSE268721).

## Code availability

Analyses were performed using publicly available software. Analysis code is available from the corresponding author upon request.

## Acknowledgements

We thank the participants of the WHICAP, EFIGA, NACC, ROSMAP, ADNI, NOMAS, HABS-HD and MSBB, as well as the investigators and staff involved in data collection and curation. This work was supported by the National Institutes of Health (K01AG084849 and P30AG066462 to A.J.L.; RF1AG054023 to R.M.), the Alzheimer’s Association and the National Alzheimer’s Coordinating Center (NIAP24-1276422 to A.J.L.), the Carol and Gene Ludwig Pilot Grant in Neurodegeneration (A.J.L.), the Taub Institute Schaefer Research Scholars Award (C.K.), the German Center for Neurodegenerative Diseases (C.K.) and TAME-AD (The Thompson Family Foundation Program for Accelerated Medicine Exploration in Alzheimer’s Disease and Related Disorders of the Nervous System). WHICAP was supported by RF1AG066107 and R01AG072474; EFIGA by R01AG067501; NACC by U24AG072122 and the NIA-funded Alzheimer’s Disease Research Centers; ROSMAP by P30AG10161, P30AG72975, R01AG15819, R01AG17917 and U01AG61356; ADNI by U19AG024904; NOMAS by R01NS029993 and R01NS040807; HABS-HD by R01AG054073, R01AG058533, R01AG070862, P41EB015922 and U19AG078109; MSBB by U01AG046170 and HHSN271201300031C; and ADSP-PHC by U24AG074855. The content is solely the responsibility of the authors and does not necessarily represent the official views of the National Institutes of Health. The results published here are in whole or in part based on data obtained from the AD Knowledge Portal.

## Author contributions

A.J.L., R.M., and B.N.V. conceived and designed the study. A.J.L. and M.L. performed the statistical analyses. E.Y. and C.K. performed the cross-species analyses of human single-nucleus and zebrafish single-cell RNA-sequencing data. A.J.L., M.L., E.Y., C.K., R.M., and B.N.V. interpreted the data. A.J.L., M.L., C.K., R.M., and B.N.V. wrote the manuscript. T.I.G., D.R.-D., P.L.D.J., D.A.B., J.A.S., V.M., T.J.H., L.C.D., J.M., R.A.L., M.M., D.R., W.A.K., J.D.G., S.E.T., T.R., A.M.B., and R.M. contributed cohort resources and data. All authors reviewed and approved the final manuscript.

