## Supplementary Tables for "Genetic Interaction with Cardiometabolic Risk Factors Implicates Neurovascular Pathways in Alzheimer’s Disease"

**Supplementary Table 1. Principal component analysis of the five risk factors in each cohort and race/ethnic group. Eigenvalues, proportion of variance explained and squared loadings of each risk factor are shown for the first three principal components.**

| Cohort | PC | Eigenvalue | Proportion of variance | Cumulative proportion of variance | Variable contributions (squared loadings) | | | | |
|---|---|---|---|---|---|---|---|---|---|
| | | | | | **Hypertension** | **Diabetes** | **Heart disease** | **Stroke** | **BMI** |
| WHICAP Whites | 1 | 1.49 | 29.85 | 29.85 | 0.488 | 0.001 | 0.179 | 0.048 | 0.284 |
| | 2 | 1.1 | 22.04 | 51.89 | 0.219 | 0.181 | 0.568 | 0.014 | 0.018 |
| | 3 | 0.88 | 17.59 | 69.48 | 0.442 | 0.126 | 0.001 | 0.143 | 0.289 |
| NACC Whites | 1 | 1.51 | 30.16 | 30.16 | 0.495 | 0.006 | 0.057 | 0.064 | 0.378 |
| | 2 | 1.05 | 21.08 | 51.24 | 0.315 | 0.147 | 0.07 | 0.465 | 0.003 |
| | 3 | 0.9 | 18.02 | 69.26 | 0.292 | 0.214 | 0.275 | 0.034 | 0.185 |
| ROSMAP | 1 | 1.43 | 28.58 | 28.58 | 0.411 | 0.006 | 0.143 | 0.247 | 0.192 |
| | 2 | 1.08 | 21.52 | 50.1 | 0.377 | 0.067 | 0.12 | 0.31 | 0.125 |
| | 3 | 0.88 | 17.64 | 67.74 | 0.208 | 0.282 | 0.367 | 0.106 | 0.037 |
| ADNI | 1 | 2.81 | 56.17 | 56.17 | 0.154 | 0.968 | 0.956 | 0.975 | 0.09 |
| | 2 | 1.1 | 21.94 | 78.11 | 0.75 | 0.023 | 0.022 | 0.023 | 0.729 |
| | 3 | 0.9 | 17.95 | 96.07 | 0.661 | 0.017 | 0.02 | 0.026 | 0.678 |
| WHICAP African-Americans | 1 | 1.45 | 29.07 | 29.07 | 0.474 | 0.005 | 0.005 | 0.036 | 0.481 |
| | 2 | 1.1 | 22.1 | 51.17 | 0.287 | 0.184 | 0.309 | 0.152 | 0.068 |
| | 3 | 0.86 | 17.13 | 68.3 | 0.33 | 0.193 | 0.013 | 0.285 | 0.18 |
| NACC African-Americans | 1 | 1.41 | 28.15 | 28.15 | 0.662 | 0.626 | 0.501 | 0.352 | 0.449 |
| | 2 | 1.08 | 21.67 | 49.82 | 0.038 | 0.257 | 0.378 | 0.673 | 0.648 |
| | 3 | 0.89 | 17.86 | 67.68 | 0.258 | 0.118 | 0.072 | 0.516 | 0.180 |
| WHICAP/EFIGA Caribbean Hispanics | 1 | 1.61 | 32.28 | 32.28 | 0.422 | 0.01 | 0.148 | 0.024 | 0.396 |
| | 2 | 0.98 | 19.69 | 51.97 | 0.339 | 0.16 | 0.043 | 0.363 | 0.095 |
| | 3 | 0.84 | 16.76 | 68.73 | 0.383 | 0.088 | 0.05 | 0.231 | 0.248 |
| NOMAS | 1 | 1.4 | 28.01 | 28.01 | 0.689 | 0.528 | 0.409 | 0.177 | 0.669 |
| | 2 | 1.03 | 20.55 | 48.56 | 0.02 | 0.299 | 0.439 | 0.831 | 0.232 |
| | 3 | 0.95 | 18.96 | 67.52 | 0.133 | 0.431 | 0.697 | 0.476 | 0.177 |
| HABS-HD Whites | 1 | 1.47 | 29.40 | 29.40 | 0.629 | 0.633 | 0.358 | 0.235 | 0.698 |
| | 2 | 1.06 | 21.22 | 50.62 | 0.119 | 0.165 | 0.594 | 0.758 | 0.304 |
| | 3 | 0.91 | 18.19 | 68.81 | 0.414 | 0.208 | 0.651 | 0.520 | 0.025 |
| HABS-HD African-Americans | 1 | 1.30 | 26.00 | 26.00 | 0.610 | 0.477 | 0.412 | 0.520 | 0.511 |
| | 2 | 1.13 | 22.57 | 48.58 | 0.477 | 0.538 | 0.218 | 0.470 | 0.587 |
| | 3 | 0.95 | 19.05 | 67.62 | 0.022 | 0.255 | 0.872 | 0.310 | 0.175 |

| | | | | | | | | | |
|---|---|---|---|---|---|---|---|---|---|
| HABS-HD<br>Mexican Americans | 1 | 1.23 | 24.66 | 24.66 | 0.574 | 0.672 | 0.126 | 0.242 | 0.614 |
| | 2 | 1.18 | 23.60 | 48.25 | 0.030 | 0.044 | 0.700 | 0.702 | 0.441 |
| | 3 | 0.93 | 18.57 | 66.83 | 0.780 | 0.533 | 0.092 | 0.064 | 0.152 |

### Supplementary Table 2. Genome-wide gene by CVRF score interaction results for AD in each cohort and race/ethnic group and in the meta-analysis.

| | | Non-Hispanic Whites | | | | | | African Americans | | | | Hispanics | | | | Meta-analysis | | | |
|---|---|---|---|---|---|---|---|---|---|---|---|---|---|---|---|---|---|---|---|
| | | WHICAP | NACC | ADNI | ROSMAP | HABS-HD | | WHICAP | NACC | HABS-HD | | WHICAP/EFIGA | NOMAS | HABS-HD | | | | | |
| Gene | Chr | p | p | p | p | p | $p_{Meta}$ | p | p | p | $p_{Meta}$ | p | p | p | $p_{Meta}$ | n | z | $p_{Meta}$ | $p_{FDR}$ |
| DEFA8P | 8 | 0.053946 | 0.0027 | 0.19081 | 0.45255 | 0.52647 | 0.0002 | 0.023976 | 8.89E-02 | 0.183816 | 0.003833 | 0.258741 | 0.477522 | 0.14386 | 0.09666 | 28591 | 4.842 | 1.28E-06 | 0.005818 |
| WDR92 | 2 | 0.54046 | 0.0001 | 0.21079 | 0.11688 | 0.38262 | 9.5E-06 | 0.955045 | 0.180819 | 0.284715 | 0.1553 | 0.287712 | 0.417582 | 0.32368 | 0.1294 | 28591 | 4.838 | 1.32E-06 | 0.005818 |
| DGCR5 | 22 | 0.853147 | 0.009 | 0.55245 | 0.33566 | 0.58741 | 0.00433 | 0.62038 | 7.4E-05 | 0.470529 | 0.000216 | 0.143856 | 0.005299 | 0.43756 | 0.008084 | 28591 | 4.823 | 1.41E-06 | 0.005818 |
| PRPS1L1 | 7 | 0.07992 | 0.0003 | 0.1988 | 0.61039 | 0.97003 | 4.90E-05 | 0.030969 | 0.182817 | 0.220779 | 0.01208 | 0.407592 | 0.472527 | 0.47453 | 0.2262 | 28591 | 4.813 | 1.49E-06 | 0.005818 |
| ZNF732 | 4 | 0.721279 | 0.0064 | 0.6953 | 0.53946 | 0.11289 | 0.00215 | 0.016983 | 0.047952 | 0.135864 | 0.001246 | 0.021978 | 0.433566 | 0.24476 | 0.006381 | 28591 | 4.784 | 1.72E-06 | 0.005818 |
| ZNF876P | 4 | 0.445554 | 0.0064 | 0.60539 | 0.66134 | 0.11389 | 1.66E-03 | 0.023976 | 0.022977 | 0.212787 | 0.000841 | 0.023976 | 0.532468 | 0.59341 | 0.01676 | 28591 | 4.75 | 2.03E-06 | 0.005818 |
| KRTDAP | 19 | 0.291708 | 0.0042 | 0.57443 | 0.12488 | 0.01099 | 0.00015 | 0.671329 | 0.165834 | 0.077922 | 0.06655 | 0.045954 | 0.707293 | 0.26673 | 0.02871 | 28591 | 4.729 | 2.25E-06 | 0.005818 |
| CALM3 | 19 | 0.057942 | 0.0056 | 0.83317 | 0.16484 | 0.04396 | 0.00027 | 0.3996 | 0.012799 | 0.396603 | 0.006969 | 0.196803 | 0.285714 | 0.81918 | 0.1106 | 28591 | 4.665 | 3.09E-06 | 0.006521 |
| BMP3 | 4 | 0.102897 | 0.022 | 0.09491 | 0.27872 | 0.83217 | 0.00185 | 0.046953 | 0.759241 | 0.286713 | 0.1239 | 0.0035 | 0.148851 | 0.1019 | 0.000359 | 28591 | 4.614 | 3.96E-06 | 0.007665 |
| POMP | 13 | 0.305694 | 0.0009 | 0.73726 | 0.1988 | 0.48052 | 0.00023 | 0.280719 | 0.255744 | 0.121878 | 0.05768 | 0.158841 | 0.974026 | 0.07992 | 0.06421 | 28591 | 4.54 | 5.63E-06 | 0.009661 |
| COL4A2 | 13 | 0.272727 | 0.015 | 0.0065 | 0.01998 | 0.53546 | 0.00016 | 0.015984 | 0.523477 | 0.287712 | 0.04322 | 0.464535 | 0.087912 | 0.6973 | 0.1454 | 28591 | 4.533 | 5.82E-06 | 0.009661 |
| MORN1 | 1 | 0.953047 | 0.0032 | 0.6983 | 0.2038 | 0.03596 | 0.00054 | 0.096903 | 0.506494 | 0.037962 | 0.05159 | 0.076923 | 0.274725 | 0.57443 | 0.03035 | 28591 | 4.472 | 7.76E-06 | 0.010812 |
| PHF19 | 9 | 0.425574 | 0.0042 | 0.05994 | 0.55145 | 0.99001 | 0.00079 | 0.392607 | 0.021978 | 0.120879 | 0.006239 | 0.480519 | 0.031968 | 0.52647 | 0.1254 | 28591 | 4.451 | 8.53E-06 | 0.010812 |
| FAM110D | 1 | 0.125874 | 0.032 | 0.0054 | 0.998 | 0.16883 | 0.00114 | 0.979021 | 0.491508 | 0.602398 | 0.4708 | 0.0007 | 0.168831 | 0.4026 | 0.000199 | 28591 | 4.433 | 9.30E-06 | 0.010812 |
| ATF5 | 19 | 0.312687 | 0.027 | 0.09491 | 0.0979 | 0.32268 | 0.00134 | 0.480519 | 0.124875 | 0.214785 | 0.0507 | 0.032967 | 0.567433 | 0.16883 | 0.01177 | 28591 | 4.41 | 1.03E-05 | 0.010812 |
| PCAT7 | 9 | 0.592408 | 0.0025 | 0.42957 | 0.07393 | 0.57742 | 0.00041 | 0.468531 | 0.044955 | 0.127872 | 0.0152 | 0.651349 | 0.315684 | 0.05495 | 0.1664 | 28591 | 4.397 | 1.10E-05 | 0.010812 |
| SAMD13 | 1 | 0.943057 | 0.0004 | 0.1988 | 0.01099 | 0.63037 | 2.85E-05 | 0.699301 | 0.661339 | 0.062937 | 0.2872 | 0.348651 | 0.75025 | 0.1978 | 0.1832 | 28591 | 4.393 | 1.12E-05 | 0.010812 |
| PYGL | 14 | 0.719281 | 0.0018 | 0.82018 | 0.04296 | 0.13886 | 2.34E-04 | 0.485514 | 0.120879 | 0.352647 | 0.06038 | 0.514486 | 0.225774 | 0.17882 | 0.1343 | 28591 | 4.361 | 1.29E-05 | 0.011176 |
| RHPN1 | 8 | 0.143856 | 0.012 | 0.03996 | 0.18182 | 0.78222 | 0.00056 | 0.475524 | 0.353646 | 0.118881 | 0.1218 | 0.182817 | 0.018981 | 0.69431 | 0.03183 | 28591 | 4.357 | 1.32E-05 | 0.011176 |
| GPR45 | 2 | 0.664336 | 0.0004 | 0.22577 | 0.95704 | 0.06394 | 8.6E-05 | 0.921079 | 0.565435 | 0.320679 | 0.4269 | 0.084915 | 0.686314 | 0.45754 | 0.05241 | 28591 | 4.357 | 1.32E-05 | 0.011176 |
| VPS37A | 8 | 0.323676 | 0.0021 | 0.73726 | 0.21379 | 0.45355 | 5.26E-04 | 0.221778 | 0.27972 | 0.240759 | 0.06856 | 0.138861 | 0.57043 | 0.18581 | 0.0433 | 28591 | 4.339 | 1.43E-05 | 0.011176 |
| DERA | 12 | 0.275724 | 0.004 | 0.08791 | 0.38262 | 0.0176 | 8.5E-05 | 0.605395 | 0.03996 | 0.248751 | 0.02369 | 0.88012 | 0.227772 | 0.996 | 0.5377 | 28591 | 4.334 | 1.46E-05 | 0.011176 |
| LYSMD4 | 15 | 0.67033 | 0.0033 | 0.46354 | 0.53746 | 0.91708 | 0.00221 | 0.211788 | 0.028971 | 0.732268 | 0.01201 | 0.185814 | 0.05994 | 0.34665 | 0.03445 | 28591 | 4.33 | 1.49E-05 | 0.011176 |
| ARHGDIA | 17 | 0.258741 | 0.0009 | 0.65035 | 0.82717 | 0.88611 | 0.00071 | 0.805195 | 0.345654 | 0.185814 | 0.2072 | 0.050949 | 0.075924 | 0.62138 | 0.01152 | 28591 | 4.322 | 1.55E-05 | 0.011217 |
| LRFN1 | 19 | 0.797203 | 0.012 | 0.24076 | 0.49151 | 0.21479 | 0.00257 | 0.232767 | 0.012987 | 0.185814 | 0.002697 | 0.143856 | 0.64036 | 0.49351 | 0.09284 | 28591 | 4.316 | 1.59E-05 | 0.011217 |
| PARTICL | 2 | 0.068931 | 0.008 | 0.1998 | 0.27772 | 0.95904 | 0.00085 | 0.577423 | 0.571429 | 0.172827 | 0.2635 | 0.090909 | 0.014985 | 0.46753 | 0.006704 | 28591 | 4.296 | 1.74E-05 | 0.011872 |
| SLC22A3 | 6 | 0.162837 | 0.023 | 0.56743 | 0.06693 | 0.76723 | 0.00324 | 0.290709 | 0.005 | 0.543457 | 0.002697 | 0.320679 | 0.21978 | 0.23477 | 0.0765 | 28591 | 4.264 | 2.01E-05 | 0.012622 |
| PADI6 | 1 | 0.675325 | 0.0092 | 0.22777 | 0.39061 | 0.58142 | 0.00239 | 0.325674 | 0.188811 | 0.096903 | 0.04265 | 0.015984 | 0.929071 | 0.30569 | 0.0141 | 28591 | 4.258 | 2.07E-05 | 0.012622 |

| | | | | | | | | | | | | | | | | | | | |
|---|---|---|---|---|---|---|---|---|---|---|---|---|---|---|---|---|---|---|---|
| SH2D6 | 2 | 0.465534 | ####### | 0.85614 | 0.81419 | 0.86314 | 5.09E-05 | 0.276723 | 0.867133 | 0.562438 | 0.4004 | 0.154845 | 0.949051 | 0.65335 | 0.1625 | 28591 | 4.255 | 2.09E-05 | 0.012622 |
| CALD1 | 7 | 0.060939 | 0.0074 | 0.34565 | 0.35864 | 0.8042 | 0.00103 | 0.448551 | 0.090909 | 0.576424 | 0.05476 | 0.096903 | 0.718282 | 0.19081 | 0.04438 | 28591 | 4.252 | 2.12E-05 | 0.012622 |
| ZFYVE21 | 14 | 0.716284 | 0.0019 | 0.995 | 0.0969 | 0.3996 | 0.00069 | 0.571429 | 0.134865 | 0.34965 | 0.07708 | 0.266733 | 0.116883 | 0.17483 | 0.05033 | 28591 | 4.244 | 2.20E-05 | 0.012783 |
| RNF213 | 17 | 0.352647 | 0.004 | 0.10789 | 0.12987 | 0.53646 | 0.00025 | 0.566434 | 0.424575 | 0.028971 | 0.1229 | 0.230769 | 0.886114 | 0.18981 | 0.1427 | 28591 | 4.227 | 2.37E-05 | 0.013446 |
| PROKR2 | 20 | 0.063936 | 0.021 | 0.04096 | 0.81119 | 0.22877 | 0.00102 | 0.008991 | 0.635365 | 0.672328 | 0.06988 | 0.340659 | 0.177822 | 0.08192 | 0.04194 | 28591 | 4.216 | 2.48E-05 | 0.01346 |
| SLC25A45 | 11 | 0.161838 | 0.0079 | 0.04296 | 0.07093 | 0.66334 | 0.00022 | 0.448551 | 0.263736 | 0.44955 | 0.1324 | 0.373626 | 0.923077 | 0.10989 | 0.1803 | 28591 | 4.198 | 2.70E-05 | 0.013638 |
| CNOT7 | 8 | 0.166833 | 0.012 | 0.16084 | 0.61339 | 0.10589 | 0.00083 | 0.255744 | 0.747253 | 0.320679 | 0.2686 | 0.062937 | 0.050949 | 0.86613 | 0.01595 | 28591 | 4.19 | 2.79E-05 | 0.013661 |
| PWRN3 | 15 | 0.161838 | 0.024 | 0.14386 | 0.47153 | 0.1039 | 0.00144 | 0.841159 | 0.01998 | 0.005999 | 0.005674 | 0.203796 | 0.949051 | 0.48551 | 0.1814 | 28591 | 4.188 | 2.82E-05 | 0.013661 |
| DENND1A | 9 | 0.155844 | 0.024 | 0.20579 | 0.64336 | 0.4046 | 0.00354 | 0.247752 | 0.192807 | 0.122877 | 0.03829 | 0.03996 | 0.659341 | 0.17283 | 0.01318 | 28591 | 4.178 | 2.94E-05 | 0.013732 |
| TRMT6 | 20 | 0.629371 | 0.048 | 0.18681 | 0.71029 | 0.17582 | 0.00999 | 0.028971 | 0.13986 | 0.043956 | 0.004255 | 0.070929 | 0.356643 | 0.04695 | 0.01284 | 28591 | 4.17 | 3.04E-05 | 0.013732 |
| DGCR2 | 22 | 0.326673 | 0.0007 | 0.61239 | 0.3976 | 0.3996 | 0.0002 | 0.93007 | 0.231768 | 0.811189 | 0.2751 | 0.274725 | 0.647353 | 0.24675 | 0.1386 | 28591 | 4.151 | 3.31E-05 | 0.014243 |
| ZNF593 | 1 | 0.008999 | 0.024 | 0.04595 | 0.8951 | 0.1968 | 0.00074 | 0.164835 | 0.979021 | 0.84016 | 0.4401 | 0.035964 | 0.364635 | 0.22078 | 0.01049 | 28591 | 4.139 | 3.49E-05 | 0.01442 |
| TAL2 | 9 | 0.473526 | 0.0056 | 0.46454 | 0.08891 | 0.39361 | 0.00074 | 0.453546 | 0.052947 | 0.923077 | 0.04653 | 0.34965 | 0.737263 | 0.0969 | 0.1589 | 28591 | 4.128 | 3.66E-05 | 0.014421 |
| CEP85 | 1 | 0.539461 | 0.016 | 0.10989 | 0.01199 | 0.46953 | 0.00062 | 0.074925 | 0.562438 | 0.274725 | 0.09553 | 0.454545 | 0.03996 | 0.86014 | 0.1327 | 28591 | 4.124 | 3.72E-05 | 0.014421 |
| ZSCAN20 | 1 | 0.993007 | 0.0014 | 0.59241 | 0.97602 | 0.1988 | 0.00113 | 0.931069 | 0.294705 | 0.615385 | 0.2975 | 0.0999 | 0.292707 | 0.06494 | 0.01018 | 28591 | 4.122 | 3.76E-05 | 0.014421 |
| PITRM1 | 10 | 0.866134 | 0.0037 | 0.54046 | 0.27572 | 0.62438 | 0.00174 | 0.949051 | 0.017982 | 0.078921 | 0.01399 | 0.331668 | 0.741259 | 0.1998 | 0.1725 | 28591 | 4.114 | 3.89E-05 | 0.014421 |
| NEURL1B | 5 | 0.061938 | 0.0255 | 0.05395 | 0.19081 | 0.57043 | 0.00095 | 0.015984 | 0.555445 | 0.242757 | 0.04436 | 0.462537 | 0.141858 | 0.26573 | 0.1288 | 28591 | 4.11 | 3.96E-05 | 0.014421 |
| TNFAIP3 | 6 | 0.44955 | 0.0599 | 0.03397 | 0.22877 | 0.01598 | 0.00152 | 0.817183 | 0.255744 | 0.818182 | 0.2662 | 0.022977 | 0.296703 | 0.63836 | 0.01119 | 28591 | 4.104 | 4.06E-05 | 0.014421 |
| MMEL1 | 1 | 0.959041 | 0.043 | 0.44655 | 0.51548 | 0.06993 | 0.01119 | 0.197802 | 0.16983 | 0.0016 | 0.008312 | 0.233766 | 0.012987 | 0.06394 | 0.009121 | 28591 | 4.094 | 4.25E-05 | 0.014421 |
| TLL2 | 10 | 0.785215 | 0.029 | 0.67233 | 0.63137 | 0.15285 | 0.0119 | 0.393606 | 0.441558 | 0.077922 | 0.1227 | 0.0018 | 0.390609 | 0.20579 | 0.000537 | 28591 | 4.084 | 4.42E-05 | 0.014421 |
| FMNL2 | 2 | 0.052947 | 0.028 | 0.77722 | 0.0038 | 0.49051 | 0.00122 | 0.243756 | 0.724276 | 0.539461 | 0.2976 | 0.035964 | 0.657343 | 0.25175 | 0.01604 | 28591 | 4.078 | 4.54E-05 | 0.014421 |

### Supplementary Table 3. Gene by individual risk factor interaction results for AD for the candidate genes.

| Gene | factor | Non-Hispanic Whites | | | | | | African Americans | | | | Hispanics | | | | Meta-analysis | |
|---|---|---|---|---|---|---|---|---|---|---|---|---|---|---|---|---|---|
| | | WHICAP | NACC | ADNI | ROSMAP | HABS-HD | | WHICAP | NACC | HABS-HD | | WHICAP | NOMAS | HABS-HD | | | |
| | | p | p | p | p | p | $p_{Meta}$ | p | p | p | $p_{Meta}$ | p | p | p | $p_{Meta}$ | z | $p_{Meta}$ |
| CALM3 | Hypertension | 0.9381 | 0.0090 | 0.4965 | 0.8551 | 0.6344 | 0.0078 | 0.6933 | 0.0015 | 0.0629 | 0.0009 | 0.6384 | 0.2448 | 0.3686 | 0.2481 | 4.22 | 2.44E-05 |
| | Diabetes | 0.1828 | 0.2058 | 0.9131 | 0.9121 | 0.2268 | 0.0889 | 0.4965 | 0.0629 | 0.4126 | 0.0364 | 0.4006 | 0.6993 | 0.1818 | 0.1759 | 2.682 | 7.31E-03 |
| | Heart disesase | 0.1658 | 0.0052 | 0.8362 | 0.4206 | 0.9111 | 0.0024 | 0.7982 | 0.5964 | 0.3956 | 0.4259 | 0.3397 | 0.2847 | 0.4496 | 0.1440 | 2.707 | 6.78E-03 |
| | Stroke | 0.2597 | 0.3017 | 0.7363 | 0.1658 | 0.4685 | 0.1241 | 0.6024 | 0.7512 | 0.7443 | 0.5415 | 0.9291 | 0.2468 | 0.2777 | 0.3728 | 1.519 | 1.29E-01 |
| | BMI | 0.1219 | 0.7213 | 0.2118 | 0.1658 | 0.0160 | 0.0744 | 0.3766 | 0.2428 | 0.3207 | 0.0940 | 0.1948 | 0.8971 | 0.0939 | 0.0827 | 2.446 | 1.45E-02 |
| POMP | Hypertension | 0.2547 | 0.0160 | 0.5594 | 0.0130 | 0.3916 | 0.0010 | 0.3896 | 0.1868 | 0.2388 | 0.0660 | 0.1738 | 0.8851 | 0.9570 | 0.2064 | 3.619 | 2.96E-04 |
| | Diabetes | 0.1678 | 0.1349 | 0.2378 | 0.7962 | 0.8452 | 0.0424 | 0.2817 | 0.6174 | 0.1668 | 0.1839 | 0.5754 | 0.0350 | 0.3666 | 0.0992 | 2.375 | 1.76E-02 |
| | Heart disesase | 0.5095 | 0.0092 | 0.7143 | 0.7782 | 0.8711 | 0.0081 | 0.8062 | 0.6354 | 0.3626 | 0.4458 | 0.1888 | 0.8961 | 0.5305 | 0.1510 | 2.411 | 1.59E-02 |
| | Stroke | 0.6044 | 0.0230 | 0.8671 | 0.9221 | 0.8621 | 0.0166 | 0.3037 | 0.5485 | 0.5604 | 0.2431 | 0.2158 | 0.0270 | 0.2268 | 0.0195 | 2.52 | 1.17E-02 |
| | BMI | 0.6943 | 0.8202 | 0.0390 | 0.9221 | 0.4705 | 0.3128 | 0.3966 | 0.3906 | 0.3067 | 0.1585 | 0.1838 | 0.1598 | 0.1988 | 0.0317 | 1.711 | 8.71E-02 |
| COL4A2 | Hypertension | 0.1558 | 0.0003 | 0.4286 | 0.1019 | 0.0300 | 0.0000 | 0.0410 | 0.7612 | 0.4895 | 0.1437 | 0.4625 | 0.4386 | 0.5704 | 0.2716 | 4.224 | 2.40E-05 |
| | Diabetes | 0.7592 | 0.1479 | 0.0052 | 0.1558 | 0.5315 | 0.0106 | 0.0440 | 0.1329 | 0.4456 | 0.0142 | 0.2677 | 0.2078 | 0.7652 | 0.1017 | 3.541 | 3.98E-04 |
| | Heart disesase | 0.7522 | 0.3497 | 0.0140 | 0.2248 | 0.6304 | 0.0529 | 0.3766 | 0.6194 | 0.2607 | 0.2463 | 0.3916 | 0.4486 | 0.5534 | 0.2305 | 2.189 | 2.86E-02 |
| | Stroke | 0.4446 | 0.7173 | 0.0190 | 0.1259 | 0.1948 | 0.1633 | 0.2947 | 0.7313 | 0.4096 | 0.3016 | 0.1119 | 0.7113 | 0.6903 | 0.0998 | 1.716 | 8.61E-02 |
| | BMI | 0.1369 | 0.9960 | 0.0220 | 0.1259 | 0.2248 | 0.1265 | 0.7313 | 0.1928 | 0.5165 | 0.1558 | 0.8911 | 0.2867 | 0.9620 | 0.5542 | 2.084 | 3.72E-02 |
| CALD1 | Hypertension | 0.0250 | 0.0310 | 0.3427 | 0.6214 | 0.6823 | 0.0046 | 0.1638 | 0.0490 | 0.9471 | 0.0197 | 0.0180 | 0.7003 | 0.2907 | 0.0089 | 3.032 | 2.43E-03 |
| | Diabetes | 0.5025 | 0.1249 | 0.6164 | 0.3836 | 0.0104 | 0.0129 | 0.5335 | 0.9001 | 0.9720 | 0.6714 | 0.5514 | 0.9341 | 0.0051 | 0.0986 | 2.117 | 3.43E-02 |
| | Heart disesase | 0.7133 | 0.4575 | 0.3037 | 0.2118 | 0.1329 | 0.1077 | 0.1139 | 0.2378 | 0.3137 | 0.0416 | 0.0450 | 0.9321 | 0.6913 | 0.0595 | 2.924 | 3.46E-03 |
| | Stroke | 0.8871 | 0.7982 | 0.2777 | 0.4226 | 0.1179 | 0.3242 | 0.5984 | 0.4615 | 0.2527 | 0.2370 | 0.5924 | 0.9001 | 0.1788 | 0.3512 | 1.568 | 1.17E-01 |
| | BMI | 0.8991 | 0.2368 | 0.7333 | 0.4036 | 0.5105 | 0.1345 | 0.9361 | 0.7443 | 0.0500 | 0.3970 | 0.5564 | 0.4186 | 0.9540 | 0.3970 | 1.295 | 1.95E-01 |

### Supplementary Table 4. Gene Ontology Biological Process over-representation analysis of genes with significant gene by CVRF score interaction for AD (FDR < 0.05).

| ID | Description | GeneRatio | p.adjust | geneID | Count | Candidate gene mapped to pathway |
|---|---|---|---|---|---|---|
| GO:1990778 | protein localization to cell periphery | 92/3015 | 0.0067679 | ITGB1/SYS1/LYPD1/SKAP1/VTI1B/CSK/ | 92 | . |
| GO:0051770 | positive regulation of nitric-oxide synthase biosynthetic process | 11/3015 | 0.0067679 | LRRK2/NOD2/KDR/MAP2K6/IL33/MAP | 11 | . |
| GO:1903829 | positive regulation of protein localization | 117/3015 | 0.0067679 | CASR/ITGB1/PRKAA1/PPIA/SESN2/SYT | 117 | . |
| GO:0034504 | protein localization to nucleus | 82/3015 | 0.0067679 | CNEP1R1/BBS4/SESN2/KPNA5/LRRK2/ | 82 | . |
| GO:0045785 | positive regulation of cell adhesion | 117/3015 | 0.0067679 | MMRN1/FSTL3/FOXO3/PRKAA1/SOCS5 | 117 | . |
| GO:0051091 | positive regulation of DNA-binding transcription factor activity | 58/3015 | 0.0075514 | TRAF1/TP53BP1/PPIA/TRIM22/MYOCD | 58 | . |
| GO:0050867 | positive regulation of cell activation | 94/3015 | 0.0097181 | TP53BP1/FOXO3/PRKAA1/SOCS5/LRRK | 94 | . |
| GO:1903037 | regulation of leukocyte cell-cell adhesion | 94/3015 | 0.0097181 | FOXO3/PRKAA1/SOCS5/TIGIT/PTAFR/S | 94 | . |
| GO:0051348 | negative regulation of transferase activity | 53/3015 | 0.0097181 | TNFAIP3/CEP85/ADARB1/SOCS5/PPIA/ | 53 | . |
| GO:0031334 | positive regulation of protein-containing complex assembly | 55/3015 | 0.0097181 | SKAP1/CSF3/MAPT/CTTN/VEGFA/CDC4 | 55 | . |
| GO:0007159 | leukocyte cell-cell adhesion | 101/3015 | 0.0097181 | ITGB1/FOXO3/PRKAA1/SOCS5/TIGIT/P | 101 | . |
| GO:0150116 | regulation of cell-substrate junction organization | 25/3015 | 0.0097181 | SFRP1/DUSP3/VEGFA/KDR/EPB41L5/C[illegible] | 25 | . |
| GO:0015711 | organic anion transport | 107/3015 | 0.0097181 | SLC22A3/SLC25A19/CYB5R4/CASR/ITG | 107 | . |
| GO:0002696 | positive regulation of leukocyte activation | 89/3015 | 0.0097181 | TP53BP1/FOXO3/PRKAA1/SOCS5/LRRK | 89 | . |
| GO:0030324 | lung development | 54/3015 | 0.0097181 | LIF/CELSR1/FBN1/CLCN2/MYOCD/FGF[illegible] | 54 | . |
| GO:0022409 | positive regulation of cell-cell adhesion | 82/3015 | 0.0097181 | MMRN1/FSTL3/FOXO3/PRKAA1/SOCS5 | 82 | . |
| GO:0051251 | positive regulation of lymphocyte activation | 82/3015 | 0.0097181 | TP53BP1/FOXO3/PRKAA1/SOCS5/CSK/ | 82 | . |
| GO:0010563 | negative regulation of phosphorus metabolic process | 76/3015 | 0.0097181 | CALM3/TNFAIP3/CEP85/FBP1/ADARB1 | 76 | CALM3 |
| GO:0045936 | negative regulation of phosphate metabolic process | 76/3015 | 0.0097181 | CALM3/TNFAIP3/CEP85/FBP1/ADARB1 | 76 | CALM3 |
| GO:0051444 | negative regulation of ubiquitin-protein transferase activity | 10/3015 | 0.0097181 | MAD2L1/USP44/PSEN1/CDKN2A/DTX3 | 10 | . |
| GO:0150115 | cell-substrate junction organization | 33/3015 | 0.0097181 | SFRP1/ITGA6/CTTN/DUSP3/VEGFA/ITG | 33 | . |
| GO:0009410 | response to xenobiotic stimulus | 104/3015 | 0.0097181 | FBP1/ACACB/FOXO3/PRKAA1/SFRP1/[illegible] | 104 | . |
| GO:1901654 | response to ketone | 59/3015 | 0.0097181 | FBP1/FOXO3/PRKAA1/SFRP1/PTAFR/G | 59 | . |
| GO:1904375 | regulation of protein localization to cell periphery | 44/3015 | 0.0097181 | ITGB1/LYPD1/VTI1B/CSK/CPLX1/VAMP | 44 | . |
| GO:0032623 | interleukin-2 production | 24/3015 | 0.0097181 | TNFAIP3/NOD2/PTPRC/SPTBN1/CARD1 | 24 | . |
| GO:0032663 | regulation of interleukin-2 production | 24/3015 | 0.0097181 | TNFAIP3/NOD2/PTPRC/SPTBN1/CARD1 | 24 | . |
| GO:1903039 | positive regulation of leukocyte cell-cell adhesion | 71/3015 | 0.0101957 | FOXO3/PRKAA1/SOCS5/PTAFR/SKAP1/ | 71 | . |
| GO:0007044 | cell-substrate junction assembly | 31/3015 | 0.0109056 | SFRP1/ITGA6/CTTN/DUSP3/VEGFA/ITG | 31 | . |
| GO:0030323 | respiratory tube development | 54/3015 | 0.0109056 | LIF/CELSR1/FBN1/CLCN2/MYOCD/FGF[illegible] | 54 | . |
| GO:0051893 | regulation of focal adhesion assembly | 23/3015 | 0.0109056 | SFRP1/DUSP3/VEGFA/KDR/EPB41L5/C[illegible] | 23 | . |

| | | | | | | |
|---|---|---|---|---|---|---|
| GO:0090109 | regulation of cell-substrate junction assembly | 23/3015 | 0.0109056 | SFRP1/DUSP3/VEGFA/KDR/EPB41L5/C[illegible] | 23 | . |
| GO:0032098 | regulation of appetite | 12/3015 | 0.0118403 | SLC22A3/BBS4/FBN1/NOD2/PPARA/M | 12 | . |
| GO:0051767 | nitric-oxide synthase biosynthetic process | 11/3015 | 0.0120868 | LRRK2/NOD2/KDR/MAP2K6/IL33/MAP | 11 | . |
| GO:0051769 | regulation of nitric-oxide synthase biosynthetic process | 11/3015 | 0.0120868 | LRRK2/NOD2/KDR/MAP2K6/IL33/MAP | 11 | . |
| GO:0006606 | protein import into nucleus | 46/3015 | 0.0150289 | KPNA5/LRRK2/KPNA2/PPP3R1/PSEN1/ | 46 | . |
| GO:0046942 | carboxylic acid transport | 84/3015 | 0.0150289 | SLC22A3/CASR/ITGB1/ACACB/SLC13A2 | 84 | . |
| GO:0007584 | response to nutrient | 46/3015 | 0.0150289 | CASR/ACACB/SFRP1/MAT2A/TSPO/F5/ | 46 | . |
| GO:0043434 | response to peptide hormone | 101/3015 | 0.0150289 | ECHDC3/FBP1/PRKAA1/SOCS2/SESN2/ | 101 | . |
| GO:0072594 | establishment of protein localization to organelle | 104/3015 | 0.0150289 | VPS37A/TNFAIP3/NEURL1B/PITRM1/P | 104 | . |
| GO:0015849 | organic acid transport | 84/3015 | 0.0150289 | SLC22A3/CASR/ITGB1/ACACB/SLC13A2 | 84 | . |
| GO:0051092 | positive regulation of NF-kappaB transcription factor activity | 36/3015 | 0.0150289 | TRAF1/PPIA/TRIM22/NOD2/IL18R1/PR | 36 | . |
| GO:0032096 | negative regulation of response to food | 8/3015 | 0.0150289 | BBS4/PPARA/MKKS/GHSR/CARTPT/LE[illegible] | 8 | . |
| GO:0032099 | negative regulation of appetite | 8/3015 | 0.0150289 | BBS4/PPARA/MKKS/GHSR/CARTPT/LE[illegible] | 8 | . |
| GO:0032108 | negative regulation of response to nutrient levels | 8/3015 | 0.0150289 | BBS4/PPARA/MKKS/GHSR/CARTPT/LE[illegible] | 8 | . |
| GO:0045070 | positive regulation of viral genome replication | 14/3015 | 0.0150289 | CNOT7/TMEM39A/ADARB1/PPIA/CCL5 | 14 | . |
| GO:0150117 | positive regulation of cell-substrate junction organization | 14/3015 | 0.0150289 | SFRP1/DUSP3/VEGFA/KDR/EPB41L5/C[illegible] | 14 | . |
| GO:0032496 | response to lipopolysaccharide | 83/3015 | 0.0150289 | TNFAIP3/CNR2/PTAFR/IL37/MAPKAPK[illegible] | 83 | . |
| GO:0015718 | monocarboxylic acid transport | 48/3015 | 0.0150289 | SLC22A3/CASR/ACACB/CYP4A11/ATP8 | 48 | . |
| GO:0070534 | protein K63-linked ubiquitination | 23/3015 | 0.0150289 | RNF213/TRIM22/UBE2B/NOD2/UBE2S | 23 | . |
| GO:1900180 | regulation of protein localization to nucleus | 41/3015 | 0.0150289 | SESN2/PSEN1/RASSF5/ZC3H12A/CDKN | 41 | . |
| GO:0043086 | negative regulation of catalytic activity | 108/3015 | 0.0150289 | TNFAIP3/CEP85/ADARB1/CAAP1/SOCS | 108 | . |
| GO:0046851 | negative regulation of bone remodeling | 10/3015 | 0.0150289 | TNFAIP3/SFRP1/CSK/UBASH3B/CARTPT | 10 | . |
| GO:0009743 | response to carbohydrate | 61/3015 | 0.0150289 | FBP1/CASR/FOXO3/PRKAA1/SESN2/US | 61 | . |
| GO:1901873 | regulation of post-translational protein modification | 63/3015 | 0.0150289 | TNFAIP3/DCUN1D4/PPIA/MAD2L1/SP[illegible] | 63 | . |
| GO:0032743 | positive regulation of interleukin-2 production | 15/3015 | 0.0152519 | PTPRC/SPTBN1/CARD11/TRAF6/ANXA1 | 15 | . |
| GO:0043410 | positive regulation of MAPK cascade | 105/3015 | 0.0168109 | FPR2/CASR/SPAG9/PPIA/LIF/HCRTR1/L | 105 | . |
| GO:0072659 | protein localization to plasma membrane | 71/3015 | 0.0168282 | ITGB1/SYS1/LYPD1/SKAP1/VTI1B/CSK/ | 71 | . |
| GO:0097305 | response to alcohol | 67/3015 | 0.0168282 | FBP1/LANCL2/FOXO3/PRKAA1/SFRP1/ | 67 | . |
| GO:0070663 | regulation of leukocyte proliferation | 66/3015 | 0.0168282 | TNFAIP3/RASSF5/CD70/CCL5/IL6ST/SC | 66 | . |
| GO:0060541 | respiratory system development | 57/3015 | 0.0168282 | LIF/CELSR1/FBN1/CLCN2/MYOCD/FGF[illegible] | 57 | . |
| GO:0050870 | positive regulation of T cell activation | 64/3015 | 0.0168282 | FOXO3/PRKAA1/SOCS5/CSK/NOD2/GL | 64 | . |
| GO:0051170 | import into nucleus | 46/3015 | 0.0181143 | KPNA5/LRRK2/KPNA2/PPP3R1/PSEN1/ | 46 | . |
| GO:0009750 | response to fructose | 7/3015 | 0.0191895 | PCK1/GCKR/PPARA/TNF/SREBF1/SLC2[illegible] | 7 | . |
| GO:0048041 | focal adhesion assembly | 27/3015 | 0.0191895 | SFRP1/CTTN/DUSP3/VEGFA/KDR/EPB4 | 27 | . |

| | | | | | | |
|---|---|---|---|---|---|---|
| GO:0002237 | response to molecule of bacterial origin | 86/3015 | 0.0191895 | TNFAIP3/CNR2/PTAFR/IL37/MAPKAPK[illegible] | 86 | . |
| GO:0034104 | negative regulation of tissue remodeling | 11/3015 | 0.0191895 | TNFAIP3/SFRP1/CSK/UBASH3B/CARTPT | 11 | . |
| GO:0031053 | primary miRNA processing | 10/3015 | 0.0215927 | DGCR8/PUS10/METTL3/SMAD1/BMP4 | 10 | . |
| GO:0050863 | regulation of T cell activation | 89/3015 | 0.0222422 | FOXO3/PRKAA1/SOCS5/TIGIT/CSK/NO[illegible] | 89 | . |
| GO:0051223 | regulation of protein transport | 99/3015 | 0.0222422 | SYT7/CASR/PPIA/SFRP1/APBB1/CSK/C[illegible] | 99 | . |
| GO:0045779 | negative regulation of bone resorption | 9/3015 | 0.0222422 | TNFAIP3/CSK/UBASH3B/CARTPT/TME[illegible] | 9 | . |
| GO:0070661 | leukocyte proliferation | 79/3015 | 0.0225537 | TNFAIP3/GAPT/RASSF5/CD70/CCL5/IL6 | 79 | . |
| GO:0042327 | positive regulation of phosphorylation | 105/3015 | 0.0233523 | CALM3/ITLN1/PPIA/ITGA6/CLEC6A/LIF | 105 | CALM3 |
| GO:0048524 | positive regulation of viral process | 22/3015 | 0.0237975 | CNOT7/TMEM39A/ADARB1/PPIA/KPN[illegible] | 22 | . |
| GO:0050670 | regulation of lymphocyte proliferation | 59/3015 | 0.0253041 | RASSF5/CD70/CCL5/IL6ST/SCGB1A1/SL | 59 | . |
| GO:0033673 | negative regulation of kinase activity | 44/3015 | 0.0253041 | TNFAIP3/CEP85/ADARB1/SOCS5/PPIA/ | 44 | . |
| GO:0035196 | miRNA processing | 17/3015 | 0.0254379 | AGO2/HOXB-AS3/ZC3H7A/DGCR8/PUS | 17 | . |
| GO:0043254 | regulation of protein-containing complex assembly | 96/3015 | 0.0254379 | BBS4/MEFV/KANK3/STXBP5/SKAP1/CS | 96 | . |
| GO:0042326 | negative regulation of phosphorylation | 62/3015 | 0.0254379 | CALM3/TNFAIP3/CEP85/ADARB1/SOCS | 62 | . |
| GO:1901655 | cellular response to ketone | 32/3015 | 0.0254379 | FBP1/FOXO3/PRKAA1/SFRP1/GNAI1/P | 32 | . |
| GO:0007160 | cell-matrix adhesion | 59/3015 | 0.0254379 | ITGB1/SFRP1/ITGA6/SKAP1/CTTN/MU[illegible] | 59 | . |
| GO:0050679 | positive regulation of epithelial cell proliferation | 54/3015 | 0.0254379 | TNFAIP3/SFRP1/AKT3/TGFBR1/FGFR2/ | 54 | . |
| GO:0002819 | regulation of adaptive immune response | 55/3015 | 0.0254379 | TNFAIP3/TP53BP1/PRKAA1/SOCS5/CLE | 55 | . |
| GO:0032273 | positive regulation of protein polymerization | 28/3015 | 0.0254379 | CSF3/MAPT/CTTN/CDC42EP1/GIT1/HS | 28 | . |
| GO:2000628 | regulation of miRNA metabolic process | 28/3015 | 0.0254379 | FOXO3/MYOCD/VEGFA/ZC3H12A/SRF/ | 28 | . |
| GO:0048732 | gland development | 99/3015 | 0.0255198 | TNFAIP3/HOXB3/PAX8/HOXD9/FOXB1/ | 99 | . |
| GO:0010001 | glial cell differentiation | 64/3015 | 0.0259894 | LIF/SLC45A3/MAPT/CLCN2/CSK/MFSD[illegible] | 64 | . |
| GO:0001503 | ossification | 100/3015 | 0.0259894 | BMP3/FSTL3/CASR/SFRP1/IGSF10/RIP[illegible] | 100 | . |
| GO:0032107 | regulation of response to nutrient levels | 14/3015 | 0.0259894 | BBS4/FBN1/PPARA/MKKS/GHSR/CART | 14 | . |
| GO:0044772 | mitotic cell cycle phase transition | 102/3015 | 0.0259894 | CALM3/ITGB1/MAD2L1/XRCC3/GML/R | 102 | CALM3 |
| GO:0045786 | negative regulation of cell cycle | 93/3015 | 0.0259894 | ATF5/TNFAIP3/TP53BP1/MAD2L1/XRC | 93 | . |
| GO:0002263 | cell activation involved in immune response | 74/3015 | 0.0259894 | TP53BP1/SOCS5/PTAFR/GAPT/IL18R1/ | 74 | . |
| GO:0007601 | visual perception | 55/3015 | 0.0260765 | GJA3/BBS4/PDCL/RPGRIP1/LAMB2/LCT | 55 | . |
| GO:0071322 | cellular response to carbohydrate stimulus | 43/3015 | 0.0264899 | FBP1/CASR/FOXO3/PRKAA1/USF2/PCK | 43 | . |
| GO:0001952 | regulation of cell-matrix adhesion | 35/3015 | 0.0267779 | SFRP1/SKAP1/DUSP3/VEGFA/KDR/CCL | 35 | . |
| GO:0048286 | lung alveolus development | 19/3015 | 0.0267779 | LIF/FBN1/MYOCD/FGFR2/TGFB3/KDR/ | 19 | . |
| GO:0033273 | response to vitamin | 28/3015 | 0.0270028 | CASR/SFRP1/TSPO/F5/MDM2/ALPL/M | 28 | . |
| GO:1903320 | regulation of protein modification by small protein conjugation or removal | 60/3015 | 0.0270028 | TNFAIP3/DCUN1D4/PPIA/MAD2L1/SP[illegible] | 60 | . |
| GO:0002366 | leukocyte activation involved in immune response | 73/3015 | 0.0271328 | TP53BP1/SOCS5/PTAFR/GAPT/IL18R1/ | 73 | . |

| | | | | | | |
|---|---|---|---|---|---|---|
| GO:0140962 | multicellular organismal-level chemical homeostasis | 25/3015 | 0.028229 | CYP4A11/VEGFA/KDR/INPP5K/CFTR/M | 25 | . |
| GO:0032095 | regulation of response to food | 9/3015 | 0.0283564 | BBS4/FBN1/PPARA/MKKS/GHSR/CART | 9 | . |
| GO:0046643 | regulation of gamma-delta T cell activation | 7/3015 | 0.0283564 | NOD2/PTPRC/LEF1/SYK/NCKAP1L/SOX | 7 | . |
| GO:0031400 | negative regulation of protein modification process | 78/3015 | 0.0283564 | CALM3/TNFAIP3/CEP85/ADARB1/PRKA | 78 | . |
| GO:1905475 | regulation of protein localization to membrane | 49/3015 | 0.0292511 | ITGB1/LYPD1/VTI1B/CSK/CPLX1/VAMP | 49 | . |
| GO:0034116 | positive regulation of heterotypic cell-cell adhesion | 8/3015 | 0.0292511 | SKAP1/FLOT1/FGG/TNF/FGB/CD44/IL1 | 8 | . |
| GO:0007249 | canonical NF-kappaB signal transduction | 75/3015 | 0.0294462 | TNFAIP3/TRAF1/REL/CLEC6A/TRIM22/ | 75 | . |
| GO:0001822 | kidney development | 74/3015 | 0.0298017 | PAX8/SFRP1/GREB1L/CYP4A11/LIF/AP | 74 | . |
| GO:0032944 | regulation of mononuclear cell proliferation | 59/3015 | 0.0308342 | RASSF5/CD70/CCL5/IL6ST/SCGB1A1/SL | 59 | . |
| GO:0046850 | regulation of bone remodeling | 18/3015 | 0.0317815 | TNFAIP3/SYT7/SFRP1/CSK/SLC4A2/SYK | 18 | . |
| GO:0046651 | lymphocyte proliferation | 69/3015 | 0.0320194 | GAPT/RASSF5/CD70/CCL5/IL6ST/SCGB | 69 | . |
| GO:0038202 | TORC1 signaling | 32/3015 | 0.0320194 | ATXN3/PRKAA1/MAT2A/SESN2/NPRL3 | 32 | . |
| GO:1990542 | mitochondrial transmembrane transport | 30/3015 | 0.0329598 | SLC25A2/SLC25A13/CHCHD4/TOMM70 | 30 | . |
| GO:0046822 | regulation of nucleocytoplasmic transport | 33/3015 | 0.0329598 | PSEN1/MDM2/ZC3H12A/PTPN14/NUP | 33 | . |
| GO:0010948 | negative regulation of cell cycle process | 75/3015 | 0.0329598 | ATF5/TP53BP1/MAD2L1/XRCC3/GML/[illegible] | 75 | . |
| GO:0001933 | negative regulation of protein phosphorylation | 57/3015 | 0.0329598 | CALM3/TNFAIP3/CEP85/ADARB1/SOCS | 57 | . |
| GO:0050953 | sensory perception of light stimulus | 55/3015 | 0.0332209 | GJA3/BBS4/PDCL/RPGRIP1/LAMB2/LCT | 55 | . |
| GO:0048545 | response to steroid hormone | 77/3015 | 0.0333093 | FOXO3/SFRP1/PTAFR/IL1RN/GLB1/TSP | 77 | . |
| GO:1902894 | negative regulation of miRNA transcription | 12/3015 | 0.0333093 | VEGFA/SRF/SOX9/LILRB4/PPARA/BMP | 12 | . |
| GO:0051258 | protein polymerization | 68/3015 | 0.0333093 | TTC17/BBS4/KANK3/CSF3/WASF1/MA[illegible] | 68 | . |
| GO:1904666 | regulation of ubiquitin protein ligase activity | 10/3015 | 0.0340754 | MAD2L1/USP44/UBE2S/CDKN2A/BAG2 | 10 | . |
| GO:0009914 | hormone transport | 75/3015 | 0.0340754 | SNX19/PAX8/SYT7/CYB5R4/CASR/SFRP | 75 | . |
| GO:0007173 | epidermal growth factor receptor signaling pathway | 32/3015 | 0.0344018 | SOCS5/PLCE1/RALB/DUSP3/PSEN1/PLC | 32 | . |
| GO:0030217 | T cell differentiation | 73/3015 | 0.0347476 | FOXO3/SOCS5/USP44/IL18R1/GLI2/IL6 | 73 | . |
| GO:0019362 | pyridine nucleotide metabolic process | 44/3015 | 0.0347476 | DERA/FBP1/ADPGK/PGM1/ACACB/PRK | 44 | . |
| GO:0046496 | nicotinamide nucleotide metabolic process | 44/3015 | 0.0347476 | DERA/FBP1/ADPGK/PGM1/ACACB/PRK | 44 | . |
| GO:0070918 | regulatory ncRNA processing | 22/3015 | 0.035285 | AGO2/HOXB-AS3/ZC3H7A/HENMT1/D[illegible] | 22 | . |
| GO:0032943 | mononuclear cell proliferation | 70/3015 | 0.035285 | GAPT/RASSF5/CD70/CCL5/IL6ST/SCGB | 70 | . |
| GO:0043122 | regulation of canonical NF-kappaB signal transduction | 70/3015 | 0.035285 | TNFAIP3/TRAF1/REL/CLEC6A/TRIM22/ | 70 | . |
| GO:0051090 | regulation of DNA-binding transcription factor activity | 81/3015 | 0.035285 | TNFAIP3/TRAF1/TP53BP1/PPIA/TRIM2 | 81 | . |
| GO:0010634 | positive regulation of epithelial cell migration | 17/3015 | 0.035285 | PLCG1/EPB41L5/SOX9/ENPP2/EPB41L4 | 17 | . |
| GO:0070849 | response to epidermal growth factor | 17/3015 | 0.035285 | CAD/DUSP3/PLCG1/DAB2IP/INPP5K/S[illegible] | 17 | . |
| GO:0010586 | miRNA metabolic process | 31/3015 | 0.035285 | AGO2/FOXO3/MYOCD/VEGFA/ZC3H12 | 31 | . |
| GO:0097306 | cellular response to alcohol | 31/3015 | 0.035285 | FBP1/LANCL2/FOXO3/PRKAA1/SFRP1/ | 31 | . |

| | | | | | | |
|---|---|---|---|---|---|---|
| GO:0032781 | positive regulation of ATP-dependent activity | 15/3015 | 0.0355478 | AHSA1/TOR1AIP1/MSH6/TOR1AIP2/F[illegible] | 15 | . |
| GO:0043549 | regulation of kinase activity | 99/3015 | 0.0356438 | CALM3/TNFAIP3/CEP85/ADARB1/SOCS | 99 | . |
| GO:0072001 | renal system development | 75/3015 | 0.0360282 | PAX8/SFRP1/GREB1L/CYP4A11/LIF/AP[illegible] | 75 | . |
| GO:0045927 | positive regulation of growth | 61/3015 | 0.0360282 | DNPH1/BBS4/ACACB/SFRP1/MAPT/TG | 61 | . |
| GO:0072524 | pyridine-containing compound metabolic process | 45/3015 | 0.0360282 | DERA/FBP1/ADPGK/PGM1/ACACB/PRK | 45 | . |
| GO:0042306 | regulation of protein import into nucleus | 20/3015 | 0.0372095 | PSEN1/ZC3H12A/HSP90AA1/MAVS/PK | 20 | . |
| GO:0034695 | response to prostaglandin E | 12/3015 | 0.040763 | PRKAA1/SFRP1/GNAI1/PTGER2/PAX6/ | 12 | . |
| GO:0090594 | inflammatory response to wounding | 12/3015 | 0.040763 | EXTL3/GIT1/WDR83/GRN/IL33/TNF/SI[illegible] | 12 | . |
| GO:0042063 | gliogenesis | 79/3015 | 0.040763 | LIF/SLC45A3/TSPO/MAPT/CLCN2/CSK/ | 79 | . |
| GO:0035094 | response to nicotine | 18/3015 | 0.040763 | LYPD1/CHRNB3/SLC6A3/PPARA/SLC7A | 18 | . |
| GO:0008645 | hexose transmembrane transport | 33/3015 | 0.0419142 | ITLN1/ACACB/MEF2A/SESN2/SLC45A3/ | 33 | . |
| GO:0045907 | positive regulation of vasoconstriction | 13/3015 | 0.0426934 | CASR/FGG/ADD3/TBXA2R/GJA5/TRPM | 13 | . |
| GO:0050900 | leukocyte migration | 88/3015 | 0.0427081 | FPR2/ITGB1/CNR2/PPIA/ITGA6/PTAFR/ | 88 | . |
| GO:0034694 | response to prostaglandin | 14/3015 | 0.0433511 | PRKAA1/SFRP1/GNAI1/HMGCS2/PTGE | 14 | . |
| GO:0051438 | regulation of ubiquitin-protein transferase activity | 15/3015 | 0.0433511 | MAD2L1/USP44/PSEN1/UBE2S/CDKN2 | 15 | . |
| GO:0016042 | lipid catabolic process | 78/3015 | 0.0435522 | PNPLA6/ACACB/PRKAA1/SESN2/CYP4A | 78 | . |
| GO:1903522 | regulation of blood circulation | 62/3015 | 0.0439079 | CALM3/CASR/ITGB1/MEF2A/POPDC2/ | 62 | . |
| GO:0006457 | protein folding | 55/3015 | 0.0441713 | AHSA1/PDIA4/PDIA3/PPIA/FUT10/PO[illegible] | 55 | . |
| GO:0043627 | response to estrogen | 22/3015 | 0.045057 | PRKAA1/SFRP1/TGFB3/MDM2/HOXA1 | 22 | . |
| GO:0031032 | actomyosin structure organization | 52/3015 | 0.0451728 | RHPN1/BBS4/ITGB1/MEF2A/SFRP1/MY | 52 | . |
| GO:0061900 | glial cell activation | 19/3015 | 0.0453925 | SYT11/MAPT/LRRK2/PSEN1/PTPRC/TT | 19 | . |
| GO:0002822 | regulation of adaptive immune response based on somatic recombination o | 50/3015 | 0.0454198 | TNFAIP3/TP53BP1/PRKAA1/SOCS5/CLE | 50 | . |
| GO:0018209 | peptidyl-serine modification | 43/3015 | 0.0456123 | MAPKAPK3/LIF/LRRK2/TGFBR1/PCK1/[illegible] | 43 | . |
| GO:0051495 | positive regulation of cytoskeleton organization | 46/3015 | 0.0456123 | SFRP1/CSF3/WASF1/MAPT/TGFBR1/CT | 46 | . |
| GO:0010720 | positive regulation of cell development | 98/3015 | 0.0456123 | ITGB1/FOXO3/SOCS5/LIF/TSPO/MAPT/ | 98 | . |
| GO:1901888 | regulation of cell junction assembly | 62/3015 | 0.0456769 | LRFN1/SFRP1/DUSP3/VEGFA/PRKCH/F | 62 | . |
| GO:0042060 | wound healing | 95/3015 | 0.0456769 | TNFAIP3/MMRN1/PDIA3/SYT7/ITGB1/ | 95 | . |
| GO:0001934 | positive regulation of protein phosphorylation | 97/3015 | 0.0456769 | CALM3/ITLN1/PPIA/CLEC6A/LIF/CSF3/[illegible] | 97 | CALM3 |
| GO:0051784 | negative regulation of nuclear division | 21/3015 | 0.0456769 | MAD2L1/XRCC3/LIF/USP44/CHEK1/MA | 21 | . |
| GO:0002285 | lymphocyte activation involved in immune response | 54/3015 | 0.0456769 | TP53BP1/SOCS5/GAPT/IL18R1/PSEN1/ | 54 | . |
| GO:0048143 | astrocyte activation | 11/3015 | 0.0456769 | MAPT/PSEN1/TTBK1/GRN/TNF/C5AR1/ | 11 | . |
| GO:0051894 | positive regulation of focal adhesion assembly | 11/3015 | 0.0456769 | SFRP1/VEGFA/KDR/EPB41L5/COL16A1 | 11 | . |
| GO:0071375 | cellular response to peptide hormone stimulus | 72/3015 | 0.0458125 | ECHDC3/FBP1/PRKAA1/SOCS2/FBN1/[illegible] | 72 | . |
| GO:0051056 | regulation of small GTPase mediated signal transduction | 68/3015 | 0.0459232 | ARHGDIA/DENND1A/FBP1/ITGB1/RAL[illegible] | 68 | . |

| | | | | | | |
|---|---|---|---|---|---|---|
| GO:0070664 | negative regulation of leukocyte proliferation | 28/3015 | 0.0459232 | TNFAIP3/RASSF5/SCGB1A1/SLC4A2/PL | 28 | . |
| GO:1903432 | regulation of TORC1 signaling | 28/3015 | 0.0459232 | ATXN3/PRKAA1/MAT2A/SESN2/NPRL3 | 28 | . |
| GO:1905144 | response to acetylcholine | 17/3015 | 0.0462376 | LYPD1/TSPO/CHRNB3/RGS10/GNAQ/[illegible] | 17 | . |
| GO:1904659 | D-glucose transmembrane transport | 32/3015 | 0.0462376 | ITLN1/ACACB/MEF2A/SESN2/SLC2A1/[illegible] | 32 | . |
| GO:0001946 | lymphangiogenesis | 9/3015 | 0.0462376 | VEGFA/PTPN14/TIE1/FLT4/PPP3CB/B[illegible] | 9 | . |
| GO:1904951 | positive regulation of establishment of protein localization | 73/3015 | 0.0462376 | CASR/PRKAA1/PPIA/APBB1/PSEN1/TG | 73 | . |
| GO:0042129 | regulation of T cell proliferation | 45/3015 | 0.0462376 | CD70/CCL5/IL6ST/SCGB1A1/SLC4A2/P[illegible] | 45 | . |
| GO:0043462 | regulation of ATP-dependent activity | 20/3015 | 0.0462376 | AHSA1/OXA1L/TOR1AIP1/MSH6/TOR1 | 20 | . |
| GO:0048708 | astrocyte differentiation | 26/3015 | 0.0462376 | LIF/MAPT/MFSD8/LAMB2/PSEN1/IL6S[illegible] | 26 | . |
| GO:2000629 | negative regulation of miRNA metabolic process | 12/3015 | 0.0464567 | VEGFA/SRF/SOX9/LILRB4/PPARA/BMP | 12 | . |
| GO:0010810 | regulation of cell-substrate adhesion | 53/3015 | 0.0471271 | ATXN3/SFRP1/ITGA6/SKAP1/DUSP3/V[illegible] | 53 | . |
| GO:0043123 | positive regulation of canonical NF-kappaB signal transduction | 53/3015 | 0.0471271 | REL/CLEC6A/TRIM22/APOL3/NOD2/V[illegible] | 53 | . |
| GO:0050878 | regulation of body fluid levels | 83/3015 | 0.0471271 | MMRN1/PDIA3/FOXB1/SOCS2/PPIA/C[illegible] | 83 | . |
| GO:0060055 | angiogenesis involved in wound healing | 13/3015 | 0.0471758 | TNFAIP3/VEGFA/HPSE/KDR/SRF/TNF/[illegible] | 13 | . |
| GO:0045216 | cell-cell junction organization | 52/3015 | 0.0471758 | MPDZ/TGFBR1/CSK/HIPK1/VEGFA/TG[illegible] | 52 | . |
| GO:0150076 | neuroinflammatory response | 25/3015 | 0.0495237 | ITGB1/SYT11/MAPT/LRRK2/PSEN1/PT[illegible] | 25 | . |
| GO:0060349 | bone morphogenesis | 28/3015 | 0.0495285 | RIPPLY2/FGFR2/TGFB3/COL2A1/COL3A | 28 | . |
| GO:0031929 | TOR signaling | 44/3015 | 0.0495285 | ATXN3/PRKAA1/MAT2A/SESN2/TIPRL/ | 44 | . |
| GO:0019229 | regulation of vasoconstriction | 21/3015 | 0.0495285 | CASR/ITGB1/FGG/ADD3/TBXA2R/GJA5 | 21 | . |
| GO:0015749 | monosaccharide transmembrane transport | 33/3015 | 0.0505572 | ITLN1/ACACB/MEF2A/SESN2/SLC45A3/ | 33 | . |
| GO:0015846 | polyamine transport | 8/3015 | 0.0517007 | SLC22A3/SLC22A2/SLC47A1/ATP13A3/ | 8 | . |
| GO:1901988 | negative regulation of cell cycle phase transition | 65/3015 | 0.0524146 | ATF5/TP53BP1/MAD2L1/XRCC3/GML/[illegible] | 65 | . |
| GO:0071715 | icosanoid transport | 20/3015 | 0.0530202 | CYP4A11/SLCO2A1/SLC22A2/SYK/ABC[illegible] | 20 | . |
| GO:0000082 | G1/S transition of mitotic cell cycle | 59/3015 | 0.0534099 | ITGB1/GML/RPL26/MDM2/KLF11/SLF[illegible] | 59 | . |
| GO:0007043 | cell-cell junction assembly | 40/3015 | 0.0534099 | MPDZ/HIPK1/PRKCH/SRF/HDAC7/EPH[illegible] | 40 | . |
| GO:0018105 | peptidyl-serine phosphorylation | 40/3015 | 0.0534099 | MAPKAPK3/LIF/LRRK2/TGFBR1/PCK1/[illegible] | 40 | . |
| GO:0060041 | retina development in camera-type eye | 43/3015 | 0.0534099 | BBS4/TTLL5/RPGRIP1/CLCN2/MFSD8/[illegible] | 43 | . |
| GO:0045859 | regulation of protein kinase activity | 91/3015 | 0.0536107 | CALM3/TNFAIP3/CEP85/ADARB1/SOC[illegible] | 91 | . |
| GO:0042098 | T cell proliferation | 51/3015 | 0.0549616 | CD70/CCL5/IL6ST/SCGB1A1/SLC4A2/P[illegible] | 51 | . |
| GO:0045124 | regulation of bone resorption | 15/3015 | 0.0555141 | TNFAIP3/CSK/SLC4A2/SYK/CSF1R/TME | 15 | . |
| GO:0051938 | L-glutamate import | 15/3015 | 0.0555141 | ITGB1/PSEN1/SLC25A13/SLC3A1/ARL6 | 15 | . |
| GO:0071364 | cellular response to epidermal growth factor stimulus | 15/3015 | 0.0555141 | CAD/DUSP3/PLCG1/DAB2IP/INPP5K/S[illegible] | 15 | . |
| GO:0010632 | regulation of epithelial cell migration | 21/3015 | 0.0555141 | PLCG1/DAB2IP/EPB41L5/SOX9/ENPP2/ | 21 | . |
| GO:0031669 | cellular response to nutrient levels | 59/3015 | 0.0555141 | CASR/ATXN3/FOXO3/PRKAA1/SFRP1/[illegible] | 59 | . |

| | | | | | | |
|---|---|---|---|---|---|---|
| GO:0001945 | lymph vessel development | 12/3015 | 0.0555141 | VEGFA/PTPN14/KDR/TIE1/SYK/FLT4/P[illegible] | 12 | . |
| GO:0045577 | regulation of B cell differentiation | 13/3015 | 0.0555141 | SFRP1/CYLD/DDRGK1/CARD11/SYK/CR | 13 | . |
| GO:0048147 | negative regulation of fibroblast proliferation | 13/3015 | 0.0555141 | SFRP1/B4GALT7/DAB2IP/SKI/FTH1/CD[illegible] | 13 | . |
| GO:0006469 | negative regulation of protein kinase activity | 39/3015 | 0.0555141 | TNFAIP3/CEP85/ADARB1/SOCS5/PPIA/ | 39 | . |
| GO:0030638 | polyketide metabolic process | 6/3015 | 0.0555141 | AKR7A2/AKR1C4/AKR1B1/CBR4/AKR1[illegible] | 6 | . |
| GO:0030647 | aminoglycoside antibiotic metabolic process | 6/3015 | 0.0555141 | AKR7A2/AKR1C4/AKR1B1/CBR4/AKR1[illegible] | 6 | . |
| GO:0035655 | interleukin-18-mediated signaling pathway | 6/3015 | 0.0555141 | IL18R1/CYLD/PIK3R1/AKT1/IL18RAP/C[illegible] | 6 | . |
| GO:0044598 | doxorubicin metabolic process | 6/3015 | 0.0555141 | AKR7A2/AKR1C4/AKR1B1/CBR4/AKR1[illegible] | 6 | . |
| GO:0071351 | cellular response to interleukin-18 | 6/3015 | 0.0555141 | IL18R1/CYLD/PIK3R1/AKT1/IL18RAP/C[illegible] | 6 | . |
| GO:0072205 | metanephric collecting duct development | 6/3015 | 0.0555141 | PAX8/PTCH1/AKR1B1/PAX2/CALB1/DL | 6 | . |
| GO:1904667 | negative regulation of ubiquitin protein ligase activity | 6/3015 | 0.0555141 | MAD2L1/USP44/CDKN2A/BAG2/FBXO[illegible] | 6 | . |
| GO:0001954 | positive regulation of cell-matrix adhesion | 18/3015 | 0.0558067 | SFRP1/SKAP1/VEGFA/KDR/CCL28/EPB4 | 18 | . |
| GO:0002294 | CD4-positive, alpha-beta T cell differentiation involved in immune response | 24/3015 | 0.0561642 | SOCS5/IL18R1/IL6ST/ZC3H12A/LEF1/B | 24 | . |
| GO:0120193 | tight junction organization | 24/3015 | 0.0561642 | MPDZ/TGFBR1/TGFB3/PRKCH/SRF/EPH | 24 | . |
| GO:0031122 | cytoplasmic microtubule organization | 20/3015 | 0.0574322 | MAPT/DYNC1H1/TUBGCP4/CLIP2/WD[illegible] | 20 | . |
| GO:1903978 | regulation of microglial cell activation | 9/3015 | 0.0577859 | SYT11/LRRK2/PTPRC/TTBK1/CST7/GRN | 9 | . |
| GO:0034103 | regulation of tissue remodeling | 25/3015 | 0.0587905 | TNFAIP3/SYT7/SFRP1/CSK/SLC4A2/SYK | 25 | . |
| GO:0042310 | vasoconstriction | 25/3015 | 0.0587905 | CASR/ITGB1/GRIP2/FGG/ADD3/TBXA2 | 25 | . |
| GO:0030879 | mammary gland development | 35/3015 | 0.0588806 | HOXD9/FOXB1/SOCS2/CAD/FGFR2/VE[illegible] | 35 | . |
| GO:0042330 | taxis | 99/3015 | 0.0594916 | XCR1/FPR2/CASR/CNR2/PPIA/PTAFR/A | 99 | . |
| GO:0030111 | regulation of Wnt signaling pathway | 76/3015 | 0.0598549 | RNF213/TNFAIP3/APCDD1L/FOXO3/SF | 76 | . |
| GO:0044458 | motile cilium assembly | 23/3015 | 0.0603428 | BBS4/CFAP58/TTLL5/UBE2B/CCDC39/[illegible] | 23 | . |
| GO:0014013 | regulation of gliogenesis | 30/3015 | 0.0604858 | LIF/TSPO/CLCN2/PRKCH/IL6ST/NOTCH | 30 | . |
| GO:0032271 | regulation of protein polymerization | 49/3015 | 0.0608819 | BBS4/KANK3/CSF3/MAPT/CTTN/CDC4[illegible] | 49 | . |
| GO:1903076 | regulation of protein localization to plasma membrane | 31/3015 | 0.06152 | ITGB1/LYPD1/VTI1B/CSK/VAMP8/PRK[illegible] | 31 | . |
| GO:0002287 | alpha-beta T cell activation involved in immune response | 24/3015 | 0.0631609 | SOCS5/IL18R1/IL6ST/ZC3H12A/LEF1/B | 24 | . |
| GO:0002293 | alpha-beta T cell differentiation involved in immune response | 24/3015 | 0.0631609 | SOCS5/IL18R1/IL6ST/ZC3H12A/LEF1/B | 24 | . |
| GO:0001704 | formation of primary germ layer | 34/3015 | 0.0636497 | COL4A2/ITGB1/POFUT2/FGFR2/ITGB4/ | 34 | COL4A2 |
| GO:0001508 | action potential | 43/3015 | 0.0636497 | CALM3/CNR2/AKAP7/CLCN2/GJD2/PT[illegible] | 43 | . |
| GO:0034284 | response to monosaccharide | 51/3015 | 0.0636497 | CASR/FOXO3/PRKAA1/SESN2/USF2/EX | 51 | . |
| GO:0034219 | carbohydrate transmembrane transport | 35/3015 | 0.063746 | ITLN1/ACACB/MEF2A/SESN2/SLC45A3/ | 35 | . |
| GO:0010721 | negative regulation of cell development | 63/3015 | 0.0639985 | FSTL3/SOCS5/SFRP1/TSPO/FBN1/PSEN | 63 | . |
| GO:0071479 | cellular response to ionizing radiation | 22/3015 | 0.0639985 | PARTICL/TP53BP1/SFRP1/RPL26/MDM | 22 | . |
| GO:0150146 | cell junction disassembly | 11/3015 | 0.0654895 | ITGB1/TGFBR1/DUSP3/TGFB3/C1QC/P | 11 | . |

| | | | | | | |
|---|---|---|---|---|---|---|
| GO:0022412 | cellular process involved in reproduction in multicellular organism | 90/3015 | 0.0656154 | BBS4/DDX20/CRISP1/FOXO3/CFAP58/S | 90 | . |
| GO:0045987 | positive regulation of smooth muscle contraction | 12/3015 | 0.0658369 | PTAFR/MYOCD/CTTN/TBXA2R/SRF/GH | 12 | . |
| GO:0071360 | cellular response to exogenous dsRNA | 8/3015 | 0.0658369 | RALB/FLOT1/MAVS/IFIT1/DHX9/MUL1 | 8 | . |
| GO:0071380 | cellular response to prostaglandin E stimulus | 8/3015 | 0.0658369 | PRKAA1/SFRP1/PTGER2/PAX6/PTGER4 | 8 | . |
| GO:2000345 | regulation of hepatocyte proliferation | 8/3015 | 0.0658369 | TNFAIP3/HPN/CPB2/TNF/FBXW7/PTN/ | 8 | . |
| GO:0046879 | hormone secretion | 70/3015 | 0.0658588 | SNX19/PAX8/SYT7/CYB5R4/CASR/SFRP | 70 | . |
| GO:1900182 | positive regulation of protein localization to nucleus | 26/3015 | 0.0661097 | SESN2/PSEN1/ZC3H12A/CDKN2A/HSP9 | 26 | . |
| GO:0006575 | cellular modified amino acid metabolic process | 44/3015 | 0.0670389 | PAX8/BHMT/GGH/PLA1A/DMGDH/CG[illegible] | 44 | . |
| GO:0006935 | chemotaxis | 98/3015 | 0.0679747 | XCR1/FPR2/CASR/CNR2/PPIA/PTAFR/A | 98 | . |
| GO:0046632 | alpha-beta T cell differentiation | 34/3015 | 0.0679747 | SOCS5/IL18R1/IL6ST/ZC3H12A/SLC4A2 | 34 | . |
| GO:0050864 | regulation of B cell activation | 34/3015 | 0.0679747 | TNFAIP3/TP53BP1/SFRP1/NOD2/PMS2 | 34 | . |
| GO:0010212 | response to ionizing radiation | 36/3015 | 0.0684979 | PARTICL/TP53BP1/PRKAA1/SFRP1/RPL | 36 | . |
| GO:0045069 | regulation of viral genome replication | 24/3015 | 0.0689266 | CNOT7/TMEM39A/BTBD17/ADARB1/P | 24 | . |
| GO:0032386 | regulation of intracellular transport | 61/3015 | 0.0689674 | LRRK2/USP7/PSEN1/NEFH/MDM2/STX | 61 | . |
| GO:0001774 | microglial cell activation | 16/3015 | 0.0694892 | SYT11/MAPT/LRRK2/PTPRC/TTBK1/CST | 16 | . |
| GO:0050691 | regulation of defense response to virus by host | 15/3015 | 0.074113 | TNFAIP3/TRIM22/ZC3H12A/AIM2/HSP | 15 | . |
| GO:0051492 | regulation of stress fiber assembly | 26/3015 | 0.0742791 | RHPN1/BBS4/SFRP1/TGFBR1/RHPN2/T | 26 | . |
| GO:0015812 | gamma-aminobutyric acid transport | 9/3015 | 0.0742791 | APBA1/SLC6A6/SLC6A11/SLC6A1/NF1/ | 9 | . |
| GO:0097049 | motor neuron apoptotic process | 9/3015 | 0.0742791 | ADARB1/SPG11/RHOA/MAP2K4/ATF2/ | 9 | . |
| GO:0031396 | regulation of protein ubiquitination | 48/3015 | 0.0745278 | TNFAIP3/PPIA/MAD2L1/SPOPL/TSPO/L | 48 | . |
| GO:0042093 | T-helper cell differentiation | 23/3015 | 0.0745278 | SOCS5/IL18R1/IL6ST/ZC3H12A/LEF1/B | 23 | . |
| GO:0048644 | muscle organ morphogenesis | 23/3015 | 0.0745278 | ADARB1/LIF/TGFBR1/FGFR2/NOTCH1/ | 23 | . |
| GO:1902047 | polyamine transmembrane transport | 7/3015 | 0.0749179 | SLC22A3/SLC22A2/ATP13A3/SLC22A1/ | 7 | . |
| GO:0007264 | small GTPase-mediated signal transduction | 101/3015 | 0.0752482 | ARHGDIA/DENND1A/SH2D3C/FBP1/IT[illegible] | 101 | . |
| GO:0097193 | intrinsic apoptotic signaling pathway | 71/3015 | 0.0752601 | PPIA/JMY/LRRK2/RPL26/HIPK1/MDM2 | 71 | . |
| GO:0097242 | amyloid-beta clearance | 14/3015 | 0.0752601 | MYOCD/SRF/SYK/INSR/TNF/C5AR1/AB | 14 | . |
| GO:0150077 | regulation of neuroinflammatory response | 14/3015 | 0.0752601 | SYT11/LRRK2/PTPRC/TTBK1/CST7/GRN | 14 | . |
| GO:0002562 | somatic diversification of immune receptors via germline recombination wit | 21/3015 | 0.0757376 | TP53BP1/PMS2/PTPRC/LEF1/MSH6/HS | 21 | . |
| GO:0016444 | somatic cell DNA recombination | 21/3015 | 0.0757376 | TP53BP1/PMS2/PTPRC/LEF1/MSH6/HS | 21 | . |
| GO:0019083 | viral transcription | 17/3015 | 0.0757376 | HPN/USF2/CCL5/INPP5K/LEF1/BRD4/[illegible] | 17 | . |
| GO:0050871 | positive regulation of B cell activation | 24/3015 | 0.0759476 | TP53BP1/NOD2/PMS2/TNFSF13B/DDR | 24 | . |
| GO:0016447 | somatic recombination of immunoglobulin gene segments | 19/3015 | 0.0762575 | TP53BP1/PMS2/PTPRC/MSH6/HSPD1/ | 19 | . |
| GO:0009314 | response to radiation | 92/3015 | 0.0762575 | PARTICL/TP53BP1/FOXB1/ITGB1/PRKA | 92 | . |
| GO:2000272 | negative regulation of signaling receptor activity | 10/3015 | 0.076523 | SOCS5/PSEN1/LILRB4/EPHB2/PPARA/[illegible] | 10 | . |

| | | | | | | |
|---|---|---|---|---|---|---|
| GO:0009306 | protein secretion | 79/3015 | 0.0766421 | SNX19/PDIA4/SYT7/CYB5R4/CASR/PPIA | 79 | . |
| GO:0071692 | protein localization to extracellular region | 81/3015 | 0.0769542 | SNX19/PDIA4/SYT7/CYB5R4/CASR/PPIA | 81 | . |
| GO:0015908 | fatty acid transport | 31/3015 | 0.0775238 | CYP4A11/SLC2A1/SLCO2A1/SLC22A2/S | 31 | . |
| GO:0032355 | response to estradiol | 31/3015 | 0.0775238 | SOCS2/SFRP1/WNT8B/PTCH1/ESR2/L[illegible] | 31 | . |
| GO:0042403 | thyroid hormone metabolic process | 11/3015 | 0.0776206 | PAX8/CGA/HPN/DIO2/SULT1B1/SLC26 | 11 | . |
| GO:1904377 | positive regulation of protein localization to cell periphery | 22/3015 | 0.0779774 | ITGB1/GNAI1/PRKCH/ATP2C1/SPTBN1 | 22 | . |
| GO:0050671 | positive regulation of lymphocyte proliferation | 36/3015 | 0.0785681 | CD70/CCL5/IL6ST/TNFSF13B/PTPRC/CA | 36 | . |
| GO:0031670 | cellular response to nutrient | 16/3015 | 0.0788254 | CASR/SFRP1/MAT2A/USF2/MDM2/SR[illegible] | 16 | . |
| GO:0031589 | cell-substrate adhesion | 77/3015 | 0.0794286 | ITGB1/ATXN3/SFRP1/ITGA6/SKAP1/CT | 77 | . |
| GO:0048771 | tissue remodeling | 45/3015 | 0.0795214 | TNFAIP3/SYT7/SFRP1/LIF/CSK/MDM2/ | 45 | . |
| GO:0060348 | bone development | 50/3015 | 0.0796969 | RIPPLY2/FBN1/FGFR2/TGFB3/COL2A1/ | 50 | . |
| GO:2000347 | positive regulation of hepatocyte proliferation | 6/3015 | 0.0796969 | TNFAIP3/HPN/TNF/PTN/MED1/XBP1 | 6 | . |
| GO:0045839 | negative regulation of mitotic nuclear division | 18/3015 | 0.0799782 | MAD2L1/XRCC3/USP44/CHEK1/MAD2[illegible] | 18 | . |
| GO:0140238 | presynaptic endocytosis | 23/3015 | 0.0801683 | CALM3/SYT7/SH3GL3/SYT11/LRRK2/IT | 23 | CALM3 |
| GO:0009062 | fatty acid catabolic process | 28/3015 | 0.0814201 | ACACB/SESN2/CYP4A11/PCK1/DECR2/ | 28 | . |
| GO:0006913 | nucleocytoplasmic transport | 73/3015 | 0.0814201 | KPNA5/RANBP1/LRRK2/KPNA2/PPP3R | 73 | . |
| GO:0051169 | nuclear transport | 73/3015 | 0.0814201 | KPNA5/RANBP1/LRRK2/KPNA2/PPP3R | 73 | . |
| GO:1903706 | regulation of hemopoiesis | 90/3015 | 0.0815556 | FSTL3/FOXO3/SOCS5/SFRP1/PURB/LIF/ | 90 | . |
| GO:0071222 | cellular response to lipopolysaccharide | 52/3015 | 0.0815729 | TNFAIP3/PTAFR/IL37/CSF3/TSPO/NOD | 52 | . |
| GO:0042593 | glucose homeostasis | 59/3015 | 0.0815729 | PYGL/CYB5R4/CASR/FOXO3/PRKAA1/S | 59 | . |
| GO:0008625 | extrinsic apoptotic signaling pathway via death domain receptors | 24/3015 | 0.0819709 | TNFAIP3/SFRP1/FAIM/FGG/DAB2IP/M[illegible] | 24 | . |
| GO:0015800 | acidic amino acid transport | 21/3015 | 0.0822613 | ITGB1/PSEN1/SLC25A13/APBA1/SLC3A | 21 | . |
| GO:0045619 | regulation of lymphocyte differentiation | 51/3015 | 0.0822613 | FOXO3/SOCS5/SFRP1/GLI2/ZC3H12A/S | 51 | . |
| GO:0032868 | response to insulin | 61/3015 | 0.0822613 | ECHDC3/FBP1/PRKAA1/SESN2/CAD/SL | 61 | . |
| GO:0060828 | regulation of canonical Wnt signaling pathway | 61/3015 | 0.0822613 | FOXO3/SFRP1/LRRK2/CSNK1G3/TMEM | 61 | . |
| GO:0021915 | neural tube development | 37/3015 | 0.0822613 | BBS4/FOXB1/GPR161/CELSR1/WDR19/ | 37 | . |
| GO:0033157 | regulation of intracellular protein transport | 37/3015 | 0.0822613 | PSEN1/MDM2/ZC3H12A/PRR5L/PTPN1 | 37 | . |
| GO:0038127 | ERBB signaling pathway | 34/3015 | 0.0825831 | SOCS5/PLCE1/RALB/DUSP3/PSEN1/PL[illegible] | 34 | . |
| GO:0001837 | epithelial to mesenchymal transition | 45/3015 | 0.0825831 | SFRP1/KBTBD8/POFUT2/TGFBR1/FGFR | 45 | . |
| GO:0002292 | T cell differentiation involved in immune response | 25/3015 | 0.0826162 | SOCS5/IL18R1/IL6ST/ZC3H12A/PCK1/L | 25 | . |
| GO:0033619 | membrane protein proteolysis | 19/3015 | 0.0826699 | PSEN1/PTPN3/PACSIN3/ADAM19/TNF/ | 19 | . |
| GO:0044843 | cell cycle G1/S phase transition | 63/3015 | 0.082791 | ITGB1/GML/RPL26/APBB1/MDM2/KLF | 63 | . |
| GO:0036297 | interstrand cross-link repair | 14/3015 | 0.082791 | XRCC3/MCM9/SPRTN/FAAP20/DCLRE1 | 14 | . |
| GO:0060251 | regulation of glial cell proliferation | 14/3015 | 0.082791 | TSPO/PRKCH/NOTCH1/NTN1/SKI/TNF/ | 14 | . |

| | | | | | | |
|---|---|---|---|---|---|---|
| GO:0002200 | somatic diversification of immune receptors | 22/3015 | 0.082791 | TP53BP1/PMS2/PTPRC/LEF1/MSH6/HS | 22 | . |
| GO:0032890 | regulation of organic acid transport | 22/3015 | 0.082791 | ITGB1/CYP4A11/SLC43A2/PSEN1/SLC4 | 22 | . |
| GO:0048488 | synaptic vesicle endocytosis | 22/3015 | 0.082791 | SYT7/SH3GL3/SYT11/LRRK2/ITSN1/CLT | 22 | . |
| GO:0051899 | membrane depolarization | 26/3015 | 0.082791 | TSPO/LRRK2/CLCN2/CHRNB3/BEST2/K | 26 | . |
| GO:0030072 | peptide hormone secretion | 56/3015 | 0.082791 | SNX19/PAX8/SYT7/CYB5R4/CASR/SFR[illegible] | 56 | . |
| GO:0033500 | carbohydrate homeostasis | 59/3015 | 0.082791 | PYGL/CYB5R4/CASR/FOXO3/PRKAA1/S | 59 | . |
| GO:0035592 | establishment of protein localization to extracellular region | 79/3015 | 0.082791 | SNX19/PDIA4/SYT7/CYB5R4/CASR/PPI[illegible] | 79 | . |
| GO:0006163 | purine nucleotide metabolic process | 91/3015 | 0.082791 | PRPS1L1/DERA/DNPH1/FBP1/ADPGK/[illegible] | 91 | . |
| GO:1902905 | positive regulation of supramolecular fiber organization | 42/3015 | 0.082791 | SFRP1/CSF3/WASF1/MAPT/TGFBR1/CT | 42 | . |
| GO:0000075 | cell cycle checkpoint signaling | 47/3015 | 0.0837401 | TP53BP1/MAD2L1/XRCC3/GML/TIPRL/ | 47 | . |
| GO:0046883 | regulation of hormone secretion | 58/3015 | 0.0841499 | PAX8/SYT7/CASR/SFRP1/LIF/TSPO/VA[illegible] | 58 | . |
| GO:0002377 | immunoglobulin production | 28/3015 | 0.0842191 | TP53BP1/PMS2/PTPRC/MSH6/EPHB2/[illegible] | 28 | . |
| GO:0032231 | regulation of actin filament bundle assembly | 28/3015 | 0.0842191 | RHPN1/BBS4/SFRP1/TGFBR1/RHPN2/T | 28 | . |
| GO:0051345 | positive regulation of hydrolase activity | 71/3015 | 0.0842191 | CALM3/MEFV/ITGB1/SNX13/SFRP1/IT[illegible] | 71 | . |
| GO:0030595 | leukocyte chemotaxis | 54/3015 | 0.0842191 | FPR2/CNR2/PPIA/NOD2/CCR1/VEGFA/ | 54 | . |
| GO:0045930 | negative regulation of mitotic cell cycle | 57/3015 | 0.0842191 | MAD2L1/XRCC3/GML/RPL26/USP44/C | 57 | . |
| GO:0045933 | positive regulation of muscle contraction | 16/3015 | 0.0842191 | PTAFR/MYOCD/CTTN/TBXA2R/SRF/HS | 16 | . |
| GO:0050708 | regulation of protein secretion | 60/3015 | 0.0842191 | SYT7/CASR/PPIA/SFRP1/APBB1/TGFB3 | 60 | . |
| GO:0007093 | mitotic cell cycle checkpoint signaling | 37/3015 | 0.0842191 | MAD2L1/XRCC3/GML/RPL26/USP44/C | 37 | . |
| GO:0032006 | regulation of TOR signaling | 37/3015 | 0.0842191 | ATXN3/PRKAA1/MAT2A/SESN2/NPRL3 | 37 | . |
| GO:0002089 | lens morphogenesis in camera-type eye | 9/3015 | 0.0842191 | LCTL/HIPK1/NECTIN3/SKI/HIPK2/MEIS[illegible] | 9 | . |
| GO:0071379 | cellular response to prostaglandin stimulus | 9/3015 | 0.0842191 | PRKAA1/SFRP1/PTGER2/PAX6/PTGER4 | 9 | . |
| GO:1902644 | tertiary alcohol metabolic process | 9/3015 | 0.0842191 | AKR7A2/AKR1C4/AKR1B1/H6PD/CBR4/ | 9 | . |
| GO:0008643 | carbohydrate transport | 35/3015 | 0.084412 | ITLN1/ACACB/MEF2A/SESN2/SLC45A3/ | 35 | . |
| GO:0035148 | tube formation | 35/3015 | 0.084412 | PAX8/BBS4/CELSR1/FGFR2/VEGFA/NO | 35 | . |
| GO:0045671 | negative regulation of osteoclast differentiation | 12/3015 | 0.0846039 | FSTL3/SFRP1/FBN1/LILRB4/UBASH3B/[illegible] | 12 | . |
| GO:0050891 | multicellular organismal-level water homeostasis | 12/3015 | 0.0846039 | CYP4A11/INPP5K/CFTR/MLLT6/AKR1B | 12 | . |
| GO:0099633 | protein localization to postsynaptic specialization membrane | 12/3015 | 0.0846039 | TRAF6/CACNA2D2/GHSR/C1QL3/DAG1 | 12 | . |
| GO:0099645 | neurotransmitter receptor localization to postsynaptic specialization memb[illegible] | 12/3015 | 0.0846039 | TRAF6/CACNA2D2/GHSR/C1QL3/DAG1 | 12 | . |
| GO:0014015 | positive regulation of gliogenesis | 21/3015 | 0.0852371 | LIF/TSPO/CLCN2/PRKCH/IL6ST/NOTCH | 21 | . |
| GO:1903053 | regulation of extracellular matrix organization | 21/3015 | 0.0852371 | TGFBR1/LAMB2/ANTXR1/NOTCH1/TIE | 21 | . |
| GO:0016485 | protein processing | 55/3015 | 0.0852371 | TLL2/MMEL1/PITRM1/PCSK6/LRRK2/P | 55 | . |
| GO:0046629 | gamma-delta T cell activation | 10/3015 | 0.0852371 | NOD2/PTPRC/LEF1/SYK/JAML/NCKAP1 | 10 | . |
| GO:0062009 | secondary palate development | 10/3015 | 0.0852371 | TGFB3/LEF1/ITGB6/MMP25/WNT11/T | 10 | . |

| | | | | | | |
|---|---|---|---|---|---|---|
| GO:0015732 | prostaglandin transport | 11/3015 | 0.0852371 | SLCO2A1/SLC22A2/MAP2K6/SLCO4A1/ | 11 | . |
| GO:0042445 | hormone metabolic process | 54/3015 | 0.086836 | PAX8/ADH1C/CYP2C9/CGA/TSPO/PCSK | 54 | . |
| GO:0002790 | peptide secretion | 57/3015 | 0.0869548 | SNX19/PAX8/SYT7/CYB5R4/CASR/SFR[illegible] | 57 | . |
| GO:1905145 | cellular response to acetylcholine | 15/3015 | 0.0869548 | LYPD1/CHRNB3/RGS10/GNAQ/CHRNB[illegible] | 15 | . |
| GO:1903078 | positive regulation of protein localization to plasma membrane | 19/3015 | 0.0874715 | ITGB1/PRKCH/ATP2C1/SPTBN1/ZDHH[illegible] | 19 | . |
| GO:0046323 | D-glucose import | 22/3015 | 0.0877445 | ITLN1/ACACB/MEF2A/SESN2/SLC2A1/[illegible] | 22 | . |
| GO:0097191 | extrinsic apoptotic signaling pathway | 53/3015 | 0.0878469 | TNFAIP3/TRAF1/PDIA3/FOXO3/SFRP1/ | 53 | . |
| GO:0030098 | lymphocyte differentiation | 88/3015 | 0.0886914 | ITGB1/FOXO3/SOCS5/SFRP1/USP44/IL | 88 | . |
| GO:0032946 | positive regulation of mononuclear cell proliferation | 36/3015 | 0.0894581 | CD70/CCL5/IL6ST/TNFSF13B/PTPRC/CA | 36 | . |
| GO:0023061 | signal release | 100/3015 | 0.0898851 | SNX19/PAX8/SYT7/CYB5R4/CASR/SFR[illegible] | 100 | . |
| GO:0072044 | collecting duct development | 7/3015 | 0.0898851 | PAX8/NOTCH1/PTCH1/AKR1B1/PAX2/[illegible] | 7 | . |
| GO:0001666 | response to hypoxia | 68/3015 | 0.0910532 | CASR/FOXO3/PRKAA1/SFRP1/LIF/MYO | 68 | . |
| GO:1901991 | negative regulation of mitotic cell cycle phase transition | 47/3015 | 0.0910532 | MAD2L1/XRCC3/GML/RPL26/USP44/C | 47 | . |
| GO:0030866 | cortical actin cytoskeleton organization | 14/3015 | 0.0913719 | FMNL2/FMNL1/ANLN/EZR/TNF/NCKA[illegible] | 14 | . |
| GO:0060326 | cell chemotaxis | 70/3015 | 0.0913719 | XCR1/FPR2/CNR2/PPIA/NOD2/CCR1/V | 70 | . |
| GO:0032886 | regulation of microtubule-based process | 59/3015 | 0.0937797 | ATF5/BBS4/PRKAA1/XRCC3/MAPT/IQ[illegible] | 59 | . |
| GO:0098900 | regulation of action potential | 18/3015 | 0.0938185 | CALM3/CNR2/NPS/HCN4/TMEM161B/ | 18 | CALM3 |
| GO:0002269 | leukocyte activation involved in inflammatory response | 16/3015 | 0.0938185 | SYT11/MAPT/LRRK2/PTPRC/TTBK1/CS[illegible] | 16 | . |
| GO:0030838 | positive regulation of actin filament polymerization | 16/3015 | 0.0938185 | CSF3/CTTN/CDC42EP1/GRB2/NCKAP1/ | 16 | . |
| GO:0140353 | lipid export from cell | 16/3015 | 0.0938185 | TSPO/CRHR1/MAP2K6/POMC/TNFSF1[illegible] | 16 | . |
| GO:1903539 | protein localization to postsynaptic membrane | 16/3015 | 0.0938185 | CPLX1/GRIP2/ZDHHC2/TRAF6/CACNA2 | 16 | . |
| GO:0008217 | regulation of blood pressure | 44/3015 | 0.0946664 | BBS4/PTAFR/CYP4A11/GRIP2/ENPEP/T | 44 | . |
| GO:0033280 | response to vitamin D | 13/3015 | 0.0958636 | CASR/SFRP1/ALPL/PRKCB/VDR/SNAI2/ | 13 | . |
| GO:0042102 | positive regulation of T cell proliferation | 27/3015 | 0.0961588 | CD70/CCL5/IL6ST/TNFSF13B/PTPRC/CA | 27 | . |
| GO:0097529 | myeloid leukocyte migration | 54/3015 | 0.0967033 | FPR2/PPIA/NOD2/CCR1/VEGFA/CCL23/ | 54 | . |
| GO:0048144 | fibroblast proliferation | 28/3015 | 0.0967033 | DAZAP1/SFRP1/LIF/B4GALT7/COL3A1/ | 28 | . |
| GO:0043010 | camera-type eye development | 76/3015 | 0.0967033 | BBS4/FBN1/TTLL5/RPGRIP1/CLCN2/TG | 76 | . |
| GO:0002821 | positive regulation of adaptive immune response | 34/3015 | 0.0967033 | TP53BP1/PRKAA1/CLEC6A/SKAP1/NO[illegible] | 34 | . |
| GO:0046637 | regulation of alpha-beta T cell differentiation | 22/3015 | 0.0967463 | SOCS5/ZC3H12A/SLC4A2/ZBTB16/LILR | 22 | . |
| GO:0016311 | dephosphorylation | 50/3015 | 0.0974126 | PLPP4/FBP1/PPM1H/PTPN7/CDC25C/[illegible] | 50 | . |
| GO:0015833 | peptide transport | 59/3015 | 0.0976829 | SNX19/PAX8/SYT7/CYB5R4/CASR/SFR[illegible] | 59 | . |
| GO:0007281 | germ cell development | 81/3015 | 0.0988693 | BBS4/DDX20/FOXO3/CFAP58/CATSPE[illegible] | 81 | . |
| GO:0007292 | female gamete generation | 40/3015 | 0.0989372 | DDX20/FOXO3/MCM9/ANG/PAQR8/M | 40 | . |
| GO:0046631 | alpha-beta T cell activation | 45/3015 | 0.0989372 | SOCS5/IL18R1/IL6ST/ZC3H12A/SLC4A2 | 45 | . |

| | | | | | | |
|---|---|---|---|---|---|---|
| GO:0098534 | centriole assembly | 15/3015 | 0.09921 | CEP85/KIAA0753/CCDC61/NUP62/PLK[illegible] | 15 | . |
| GO:0009953 | dorsal/ventral pattern formation | 24/3015 | 0.1005006 | TLL2/HOXB2/SFRP1/GPR161/WDR19/[illegible] | 24 | . |
| GO:0036465 | synaptic vesicle recycling | 24/3015 | 0.1005006 | SYT7/SH3GL3/SYT11/LRRK2/ITSN1/CLT | 24 | . |
| GO:0048145 | regulation of fibroblast proliferation | 24/3015 | 0.1005006 | SFRP1/LIF/B4GALT7/DAB2IP/SKI/FTH1/ | 24 | . |
| GO:0050672 | negative regulation of lymphocyte proliferation | 24/3015 | 0.1005006 | RASSF5/SCGB1A1/SLC4A2/PLA2G5/CD | 24 | . |
| GO:0071295 | cellular response to vitamin | 11/3015 | 0.1010836 | CASR/SFRP1/MDM2/VDR/COL1A1/SNA | 11 | . |
| GO:0070673 | response to interleukin-18 | 6/3015 | 0.1010836 | IL18R1/CYLD/PIK3R1/AKT1/IL18RAP/CA | 6 | . |
| GO:0106014 | regulation of inflammatory response to wounding | 6/3015 | 0.1010836 | EXTL3/GIT1/GRN/IL33/SIGLEC10/ALOX | 6 | . |
| GO:1900153 | positive regulation of nuclear-transcribed mRNA catabolic process, deadeny | 6/3015 | 0.1010836 | CNOT7/AGO2/TNRC6B/DHX36/PABPC[illegible] | 6 | . |
| GO:0006590 | thyroid hormone generation | 9/3015 | 0.1010836 | PAX8/CGA/HPN/DIO2/SLC26A7/CPQ/[illegible] | 9 | . |
| GO:0010737 | protein kinase A signaling | 9/3015 | 0.1010836 | AKAP7/FBN1/EZR/AIP/TCP11/RDX/LCP | 9 | . |
| GO:0036303 | lymph vessel morphogenesis | 9/3015 | 0.1010836 | VEGFA/PTPN14/TIE1/FLT4/PPP3CB/BM | 9 | . |
| GO:0046599 | regulation of centriole replication | 9/3015 | 0.1010836 | NUP62/PLK2/PLK4/SASS6/CEP295/CEN | 9 | . |
| GO:0010893 | positive regulation of steroid biosynthetic process | 10/3015 | 0.1018612 | PRKAA1/CGA/GNAI1/TNF/SREBF1/IL1A | 10 | . |
| GO:0002027 | regulation of heart rate | 27/3015 | 0.1027545 | CALM3/POPDC2/MDM2/MYH7/SCN3B | 27 | . |
| GO:1902893 | regulation of miRNA transcription | 21/3015 | 0.1027545 | FOXO3/MYOCD/VEGFA/SRF/SOX9/SMA | 21 | . |
| GO:0030833 | regulation of actin filament polymerization | 33/3015 | 0.1027545 | BBS4/KANK3/CSF3/CTTN/CDC42EP1/A | 33 | . |
| GO:1903322 | positive regulation of protein modification by small protein conjugation or r | 33/3015 | 0.1027545 | DCUN1D4/LRRK2/NOD2/RASSF5/UBE2 | 33 | . |
| GO:0014002 | astrocyte development | 14/3015 | 0.1031876 | MAPT/LAMB2/PSEN1/VIM/TTBK1/GRN | 14 | . |
| GO:0046717 | acid secretion | 14/3015 | 0.1031876 | CASR/ACACB/TFF2/APBA1/TNF/SLC22A | 14 | . |
| GO:0070665 | positive regulation of leukocyte proliferation | 39/3015 | 0.1055657 | CD70/CCL5/IL6ST/TNFSF13B/PTPRC/CA | 39 | . |
| GO:1902105 | regulation of leukocyte differentiation | 71/3015 | 0.1060962 | FSTL3/FOXO3/SOCS5/SFRP1/LIF/FBN1/ | 71 | . |
| GO:0007409 | axonogenesis | 93/3015 | 0.1079365 | FOXB1/ADARB1/ITGB1/MAPT/APBB1/[illegible] | 93 | . |
| GO:0031100 | animal organ regeneration | 19/3015 | 0.108269 | CAD/NOTCH1/BAAT/PTCH1/PTPN3/CP | 19 | . |
| GO:0051783 | regulation of nuclear division | 36/3015 | 0.1095384 | MAD2L1/XRCC3/LIF/CDC25C/USP44/U | 36 | . |
| GO:0002369 | T cell cytokine production | 13/3015 | 0.1098223 | IL18R1/LILRB4/TRAF6/TRPM4/B2M/CD | 13 | . |
| GO:0002724 | regulation of T cell cytokine production | 13/3015 | 0.1098223 | IL18R1/LILRB4/TRAF6/TRPM4/B2M/CD | 13 | . |
| GO:0045616 | regulation of keratinocyte differentiation | 13/3015 | 0.1098223 | PRKCH/EXTL3/NOTCH1/VDR/ALOX15B | 13 | . |
| GO:0032635 | interleukin-6 production | 41/3015 | 0.1100513 | TNFAIP3/SOCS5/PTAFR/IL37/SYT11/CS | 41 | . |
| GO:0032675 | regulation of interleukin-6 production | 41/3015 | 0.1100513 | TNFAIP3/SOCS5/PTAFR/IL37/SYT11/CS | 41 | . |
| GO:0006790 | sulfur compound metabolic process | 71/3015 | 0.1111722 | SLC25A19/PAX8/ACACB/BHMT/MAT2A | 71 | . |
| GO:0021782 | glial cell development | 33/3015 | 0.1111722 | MAPT/PPP3R1/LAMB2/PSEN1/ITGB4/[illegible] | 33 | . |
| GO:1901875 | positive regulation of post-translational protein modification | 33/3015 | 0.1111722 | DCUN1D4/LRRK2/NOD2/RASSF5/UBE2 | 33 | . |
| GO:0072329 | monocarboxylic acid catabolic process | 32/3015 | 0.1113031 | ACACB/SESN2/CYP4A11/PCK1/DECR2/ | 32 | . |

| | | | | | | |
|---|---|---|---|---|---|---|
| GO:0002440 | production of molecular mediator of immune response | 51/3015 | 0.1113031 | TP53BP1/NOD2/IL18R1/TGFB3/PMS2/ | 51 | . |
| GO:0043087 | regulation of GTPase activity | 44/3015 | 0.1113031 | ITGB1/SNX13/SFRP1/ITGA6/SYDE1/LR[illegible] | 44 | . |
| GO:0035272 | exocrine system development | 15/3015 | 0.1113031 | CLCN2/FGFR2/TFCP2L1/TGFB3/SOX9/[illegible] | 15 | . |
| GO:1902041 | regulation of extrinsic apoptotic signaling pathway via death domain recept[illegible] | 15/3015 | 0.1113031 | TNFAIP3/SFRP1/FAIM/FGG/MAL/ARHG | 15 | . |
| GO:0007088 | regulation of mitotic nuclear division | 30/3015 | 0.1115567 | MAD2L1/XRCC3/CDC25C/USP44/CHEK | 30 | . |
| GO:0030041 | actin filament polymerization | 39/3015 | 0.111689 | TTC17/BBS4/KANK3/CSF3/WASF1/CTT | 39 | . |
| GO:0051222 | positive regulation of protein transport | 56/3015 | 0.1125152 | CASR/PPIA/APBB1/PSEN1/TGFB3/MYO | 56 | . |
| GO:1905952 | regulation of lipid localization | 43/3015 | 0.1128274 | ACACB/CYP4A11/TSPO/CRHR1/ZC3H12 | 43 | . |
| GO:0061614 | miRNA transcription | 21/3015 | 0.1128809 | FOXO3/MYOCD/VEGFA/SRF/SOX9/SMA | 21 | . |
| GO:0120192 | tight junction assembly | 21/3015 | 0.1128809 | MPDZ/PRKCH/SRF/EPHB2/CLDN7/LSR/ | 21 | . |
| GO:2000765 | regulation of cytoplasmic translation | 12/3015 | 0.1133882 | METTL3/YBX3/DHX36/PABPC1/UNK/R | 12 | . |
| GO:0090276 | regulation of peptide hormone secretion | 46/3015 | 0.1136427 | PAX8/SYT7/CASR/SFRP1/FGG/CCL5/CH | 46 | . |
| GO:0042886 | amide transport | 69/3015 | 0.1136427 | SNX19/PAX8/SYT7/CYB5R4/CASR/SFRP | 69 | . |
| GO:0034616 | response to laminar fluid shear stress | 7/3015 | 0.1136427 | TGFB3/TGFB1/NFE2L2/SMAD7/ACE/XB | 7 | . |
| GO:0071941 | nitrogen cycle metabolic process | 7/3015 | 0.1136427 | CYP2C9/SLC25A2/SEC63/ARG2/ASS1/A | 7 | . |
| GO:0072531 | pyrimidine-containing compound transmembrane transport | 7/3015 | 0.1136427 | SLC25A19/SLC22A2/SLC47A1/SLC29A1 | 7 | . |
| GO:1903798 | regulation of miRNA processing | 7/3015 | 0.1136427 | HOXB-AS3/DGCR8/BMP4/TGFB1/IL6/T | 7 | . |
| GO:0021700 | developmental maturation | 73/3015 | 0.1136427 | SNX19/AGO2/FOXO3/CATSPER4/CATS[illegible] | 73 | . |
| GO:0001890 | placenta development | 36/3015 | 0.1140231 | DAZAP1/LIF/FGFR2/TFEB/WDR83/ANG | 36 | . |
| GO:0045598 | regulation of fat cell differentiation | 35/3015 | 0.1154696 | SFRP1/VEGFA/ZC3H12A/ZBTB16/ATAT | 35 | . |
| GO:0002274 | myeloid leukocyte activation | 54/3015 | 0.1156379 | CNR2/PTAFR/SYT11/MAPT/LRRK2/VAM | 54 | . |
| GO:0050792 | regulation of viral process | 40/3015 | 0.1161257 | CNOT7/TMEM39A/BTBD17/ADARB1/P | 40 | . |
| GO:0120316 | sperm flagellum assembly | 16/3015 | 0.1161257 | BBS4/CFAP58/TTLL5/UBE2B/DRC7/CFA | 16 | . |
| GO:0042770 | signal transduction in response to DNA damage | 44/3015 | 0.1161257 | TP53BP1/FOXO3/GML/SESN2/TIPRL/W | 44 | . |
| GO:0095500 | acetylcholine receptor signaling pathway | 14/3015 | 0.1161257 | LYPD1/CHRNB3/RGS10/GNAQ/CHRNB[illegible] | 14 | . |
| GO:0120178 | steroid hormone biosynthetic process | 14/3015 | 0.1161257 | TSPO/CLCN2/AKR1B15/HSD3B2/AKR1B | 14 | . |
| GO:0045940 | positive regulation of steroid metabolic process | 11/3015 | 0.1161257 | PRKAA1/CGA/GNAI1/TNF/SREBF1/IL1A | 11 | . |
| GO:0032945 | negative regulation of mononuclear cell proliferation | 24/3015 | 0.1162921 | RASSF5/SCGB1A1/SLC4A2/PLA2G5/CD | 24 | . |
| GO:0016445 | somatic diversification of immunoglobulins | 19/3015 | 0.1162921 | TP53BP1/PMS2/PTPRC/MSH6/HSPD1/ | 19 | . |
| GO:0071219 | cellular response to molecule of bacterial origin | 53/3015 | 0.1162921 | TNFAIP3/PTAFR/IL37/CSF3/TSPO/NOD | 53 | . |
| GO:0071216 | cellular response to biotic stimulus | 58/3015 | 0.1162921 | TNFAIP3/PTAFR/IL37/CSF3/TSPO/NOD | 58 | . |
| GO:0010631 | epithelial cell migration | 25/3015 | 0.1162921 | PLCG1/DAB2IP/EPB41L5/SOX9/ENPP2/ | 25 | . |
| GO:0048736 | appendage development | 43/3015 | 0.1162921 | HOXD9/ITGA6/FGFR2/WDR19/IQCE/PS | 43 | . |
| GO:0060173 | limb development | 43/3015 | 0.1162921 | HOXD9/ITGA6/FGFR2/WDR19/IQCE/PS | 43 | . |

| | | | | | | |
|---|---|---|---|---|---|---|
| GO:0022612 | gland morphogenesis | 31/3015 | 0.1162921 | TNFAIP3/SFRP1/FGFR2/HPN/TGFB3/N[illegible] | 31 | . |
| GO:0050890 | cognition | 69/3015 | 0.1162921 | DGCR2/BBS4/FOXB1/ITGB1/LHX8/SYT1 | 69 | . |
| GO:0043367 | CD4-positive, alpha-beta T cell differentiation | 26/3015 | 0.1162921 | SOCS5/IL18R1/IL6ST/ZC3H12A/LEF1/B | 26 | . |
| GO:0046634 | regulation of alpha-beta T cell activation | 30/3015 | 0.1162921 | SOCS5/ZC3H12A/SLC4A2/ZBTB16/PTP[illegible] | 30 | . |
| GO:0120254 | olefinic compound metabolic process | 38/3015 | 0.1162921 | ADH1C/CYP4A11/CYP2C9/CLCN2/AKR1 | 38 | . |
| GO:0030038 | contractile actin filament bundle assembly | 28/3015 | 0.1162921 | RHPN1/BBS4/SFRP1/TGFBR1/RHPN2/T | 28 | . |
| GO:0043149 | stress fiber assembly | 28/3015 | 0.1162921 | RHPN1/BBS4/SFRP1/TGFBR1/RHPN2/T | 28 | . |
| GO:0034260 | negative regulation of GTPase activity | 8/3015 | 0.1162921 | LRRK2/DAB2IP/RCC2/GMIP/RDX/RRP1 | 8 | . |
| GO:1900221 | regulation of amyloid-beta clearance | 8/3015 | 0.1162921 | MYOCD/SRF/TNF/ABCA7/TTPA/LRP1/I | 8 | . |
| GO:0002726 | positive regulation of T cell cytokine production | 10/3015 | 0.1162921 | IL18R1/TRAF6/B2M/CD55/IL1B/SLAMF | 10 | . |
| GO:0034698 | response to gonadotropin | 10/3015 | 0.1162921 | PAX8/NOTCH1/GHSR/ITGA3/EDNRA/S[illegible] | 10 | . |
| GO:1902683 | regulation of receptor localization to synapse | 10/3015 | 0.1162921 | CPLX1/ZDHHC2/TRAF6/CACNA2D2/GH | 10 | . |
| GO:0045670 | regulation of osteoclast differentiation | 20/3015 | 0.1164883 | FSTL3/SFRP1/FBN1/CCR1/LILRB4/TRAF | 20 | . |
| GO:0060415 | muscle tissue morphogenesis | 20/3015 | 0.1164883 | ADARB1/TGFBR1/FGFR2/NOTCH1/COL | 20 | . |
| GO:0022604 | regulation of cell morphogenesis | 54/3015 | 0.1164883 | FMNL2/SPAG9/HPN/VEGFA/FMNL1/C[illegible] | 54 | . |
| GO:0032891 | negative regulation of organic acid transport | 9/3015 | 0.1164883 | SLC43A2/SLC43A1/ARL6IP5/PLA2R1/T[illegible] | 9 | . |
| GO:0034114 | regulation of heterotypic cell-cell adhesion | 9/3015 | 0.1164883 | IL1RN/SKAP1/FLOT1/FGG/TNF/FGB/CD | 9 | . |
| GO:0060252 | positive regulation of glial cell proliferation | 9/3015 | 0.1164883 | TSPO/PRKCH/NTN1/TNF/IL1B/PLAG1/[illegible] | 9 | . |
| GO:0072574 | hepatocyte proliferation | 9/3015 | 0.1164883 | TNFAIP3/HPN/CPB2/TNF/FBXW7/PTN/ | 9 | . |
| GO:0072575 | epithelial cell proliferation involved in liver morphogenesis | 9/3015 | 0.1164883 | TNFAIP3/HPN/CPB2/TNF/FBXW7/PTN/ | 9 | . |
| GO:0071326 | cellular response to monosaccharide stimulus | 36/3015 | 0.1166539 | CASR/FOXO3/PRKAA1/USF2/PCK1/SRF | 36 | . |
| GO:0072073 | kidney epithelium development | 36/3015 | 0.1166539 | PAX8/SFRP1/GREB1L/LIF/FGFR2/LAMB | 36 | . |
| GO:0010827 | regulation of D-glucose transmembrane transport | 21/3015 | 0.1184352 | ITLN1/MEF2A/INPP5K/RNASEL/INSR/P | 21 | . |
| GO:0032956 | regulation of actin cytoskeleton organization | 73/3015 | 0.1189737 | RHPN1/BBS4/SFRP1/KANK3/CSF3/WAS | 73 | . |
| GO:0009746 | response to hexose | 47/3015 | 0.1194257 | CASR/FOXO3/PRKAA1/SESN2/USF2/EX | 47 | . |
| GO:0016331 | morphogenesis of embryonic epithelium | 34/3015 | 0.1194257 | PAX8/BBS4/CELSR1/FGFR2/PTCH1/WD | 34 | . |
| GO:0021537 | telencephalon development | 60/3015 | 0.119917 | ATF5/BBS4/FOXB1/FUT10/LRRK2/NIN/ | 60 | . |
| GO:0060606 | tube closure | 22/3015 | 0.1202262 | BBS4/CELSR1/PTCH1/WDR83/MTHFD1 | 22 | . |
| GO:0002824 | positive regulation of adaptive immune response based on somatic recombi | 32/3015 | 0.1208009 | TP53BP1/PRKAA1/CLEC6A/NOD2/IL18 | 32 | . |
| GO:0070585 | protein localization to mitochondrion | 32/3015 | 0.1208009 | PITRM1/PRKAA1/TSPO/MAPT/LRRK2/[illegible] | 32 | . |
| GO:0019674 | NAD metabolic process | 18/3015 | 0.1208009 | NUDT13/MDH1/KMO/SLC5A8/NMNAT | 18 | . |
| GO:0051017 | actin filament bundle assembly | 38/3015 | 0.1208009 | RHPN1/CALD1/BBS4/SFRP1/TGFBR1/R | 38 | CALD1 |
| GO:2001236 | regulation of extrinsic apoptotic signaling pathway | 38/3015 | 0.1208009 | TNFAIP3/TRAF1/PDIA3/SFRP1/ITGA6/T | 38 | . |
| GO:0003231 | cardiac ventricle development | 31/3015 | 0.1208009 | PAX8/GREB1L/NPRL3/MYOCD/TGFBR1 | 31 | . |

| | | | | | | |
|---|---|---|---|---|---|---|
| GO:0032479 | regulation of type I interferon production | 31/3015 | 0.1208009 | REL/KPNA2/FLOT1/DHX33/POLR3B/CY | 31 | . |
| GO:0032606 | type I interferon production | 31/3015 | 0.1208009 | REL/KPNA2/FLOT1/DHX33/POLR3B/CY | 31 | . |
| GO:0072175 | epithelial tube formation | 31/3015 | 0.1208009 | PAX8/BBS4/CELSR1/FGFR2/VEGFA/PT[illegible] | 31 | . |
| GO:0071478 | cellular response to radiation | 42/3015 | 0.1208009 | PARTICL/TP53BP1/SFRP1/RPL26/MDM | 42 | . |
| GO:0003018 | vascular process in circulatory system | 59/3015 | 0.1208009 | SLC22A3/CASR/ITGB1/VEGFA/GRIP2/S | 59 | . |
| GO:0009615 | response to virus | 86/3015 | 0.1210193 | CNOT7/TNFAIP3/BTBD17/ADARB1/TR[illegible] | 86 | . |
| GO:0032755 | positive regulation of interleukin-6 production | 26/3015 | 0.1213627 | PTAFR/NOD2/MAVS/CARD9/ARHGEF2/ | 26 | . |
| GO:0034308 | primary alcohol metabolic process | 26/3015 | 0.1213627 | ADH1C/CLCN2/AKR1B15/AKR7A2/CYP2 | 26 | . |
| GO:0071214 | cellular response to abiotic stimulus | 71/3015 | 0.1213627 | PARTICL/TP53BP1/FBP1/SFRP1/PTAFR/ | 71 | . |
| GO:0104004 | cellular response to environmental stimulus | 71/3015 | 0.1213627 | PARTICL/TP53BP1/FBP1/SFRP1/PTAFR/ | 71 | . |
| GO:0036293 | response to decreased oxygen levels | 69/3015 | 0.1213627 | CASR/FOXO3/PRKAA1/SFRP1/LIF/MYO | 69 | . |
| GO:0006869 | lipid transport | 92/3015 | 0.1213627 | LRP10/SYT7/ATP11B/CYP4A11/ATP8B1 | 92 | . |
| GO:0035296 | regulation of tube diameter | 36/3015 | 0.1213627 | CASR/ITGB1/VEGFA/GRIP2/FGG/ADD3 | 36 | . |
| GO:0097746 | blood vessel diameter maintenance | 36/3015 | 0.1213627 | CASR/ITGB1/VEGFA/GRIP2/FGG/ADD3 | 36 | . |
| GO:0046326 | positive regulation of D-glucose import | 12/3015 | 0.1213627 | ITLN1/MEF2A/RNASEL/INSR/PIK3R1/C[illegible] | 12 | . |
| GO:0060218 | hematopoietic stem cell differentiation | 12/3015 | 0.1213627 | SFRP1/SRF/METTL3/SP7/YTHDF2/PUS7 | 12 | . |
| GO:0002695 | negative regulation of leukocyte activation | 44/3015 | 0.1213627 | TNFAIP3/CNR2/SOCS5/SFRP1/TIGIT/SY | 44 | . |
| GO:0007611 | learning or memory | 60/3015 | 0.1213627 | FOXB1/ITGB1/LHX8/SYT11/MAPT/PSE[illegible] | 60 | . |
| GO:0002204 | somatic recombination of immunoglobulin genes involved in immune respo | 16/3015 | 0.1213627 | TP53BP1/PMS2/PTPRC/MSH6/HSPD1/ | 16 | . |
| GO:0002208 | somatic diversification of immunoglobulins involved in immune response | 16/3015 | 0.1213627 | TP53BP1/PMS2/PTPRC/MSH6/HSPD1/ | 16 | . |
| GO:0045190 | isotype switching | 16/3015 | 0.1213627 | TP53BP1/PMS2/PTPRC/MSH6/HSPD1/ | 16 | . |
| GO:0060425 | lung morphogenesis | 16/3015 | 0.1213627 | LIF/CELSR1/FGFR2/SRF/SOX9/HIPK2/F[illegible] | 16 | . |
| GO:0062237 | protein localization to postsynapse | 16/3015 | 0.1213627 | CPLX1/GRIP2/ZDHHC2/TRAF6/CACNA2 | 16 | . |
| GO:0006694 | steroid biosynthetic process | 43/3015 | 0.1213627 | DDX20/PRKAA1/CGA/TSPO/CLCN2/GN | 43 | . |
| GO:0030258 | lipid modification | 43/3015 | 0.1213627 | RNF213/PLPP4/ACACB/PRKAA1/SESN2 | 43 | . |
| GO:0045580 | regulation of T cell differentiation | 43/3015 | 0.1213627 | FOXO3/SOCS5/GLI2/ZC3H12A/SLC4A2/ | 43 | . |
| GO:0042130 | negative regulation of T cell proliferation | 20/3015 | 0.1213627 | SCGB1A1/SLC4A2/PLA2G5/CDKN2A/LI[illegible] | 20 | . |
| GO:0001678 | intracellular glucose homeostasis | 39/3015 | 0.1213627 | CASR/FOXO3/PRKAA1/USF2/PCK1/SRF | 39 | . |
| GO:0002791 | regulation of peptide secretion | 46/3015 | 0.1213627 | PAX8/SYT7/CASR/SFRP1/FGG/CCL5/CH | 46 | . |
| GO:0050777 | negative regulation of immune response | 46/3015 | 0.1213627 | CNOT7/TNFAIP3/SOCS5/NOD2/PLCG1/ | 46 | . |
| GO:0090087 | regulation of peptide transport | 46/3015 | 0.1213627 | PAX8/SYT7/CASR/SFRP1/FGG/CCL5/CH | 46 | . |
| GO:0009304 | tRNA transcription | 6/3015 | 0.1213627 | GTF3C3/BRF1/POLR2F/GTF3C5/POLR3 | 6 | . |
| GO:0014051 | gamma-aminobutyric acid secretion | 6/3015 | 0.1213627 | APBA1/SLC6A1/NF1/TRH/TRPC4/CACN | 6 | . |
| GO:0021702 | cerebellar Purkinje cell differentiation | 6/3015 | 0.1213627 | LHX5/HERC1/TTLL1/CEND1/AGTPBP1/ | 6 | . |

| | | | | | | |
|---|---|---|---|---|---|---|
| GO:0042362 | fat-soluble vitamin biosynthetic process | 6/3015 | 0.1213627 | CYP2R1/TNF/SNAI2/IFNG/CYP3A4/PLT | 6 | . |
| GO:0042492 | gamma-delta T cell differentiation | 6/3015 | 0.1213627 | PTPRC/LEF1/SYK/NCKAP1L/SOX13/STA | 6 | . |
| GO:0048711 | positive regulation of astrocyte differentiation | 6/3015 | 0.1213627 | LIF/IL6ST/NOTCH1/MAG/TTBK1/BIN1 | 6 | . |
| GO:0052803 | imidazole-containing compound metabolic process | 6/3015 | 0.1213627 | SLC22A3/HDC/UROC1/PRG3/TRH/MTH | 6 | . |
| GO:0070561 | vitamin D receptor signaling pathway | 6/3015 | 0.1213627 | VDR/SNAI2/MED1/KANK2/RXRA/NCOA | 6 | . |
| GO:0071679 | commissural neuron axon guidance | 6/3015 | 0.1213627 | VEGFA/PTCH1/EPHB2/NFIB/RYK/DAG1 | 6 | . |
| GO:1905668 | positive regulation of protein localization to endosome | 6/3015 | 0.1213627 | VEGFA/ABHD17C/DTX3L/EZR/RDX/RO[illegible] | 6 | . |
| GO:0018107 | peptidyl-threonine phosphorylation | 21/3015 | 0.1233487 | CALM3/LRRK2/CAD/CHEK1/INPP5K/PP | 21 | CALM3 |
| GO:0007369 | gastrulation | 45/3015 | 0.1233487 | COL4A2/ITGB1/SFRP1/IL1RN/POFUT2/ | 45 | COL4A2 |
| GO:0045604 | regulation of epidermal cell differentiation | 17/3015 | 0.1233487 | PRKCH/EXTL3/NOTCH1/PTCH1/GDF3/[illegible] | 17 | . |
| GO:0046324 | regulation of D-glucose import | 17/3015 | 0.1233487 | ITLN1/MEF2A/RNASEL/INSR/PIK3R1/C[illegible] | 17 | . |
| GO:0055008 | cardiac muscle tissue morphogenesis | 17/3015 | 0.1233487 | TGFBR1/FGFR2/NOTCH1/MYH7/HAND | 17 | . |
| GO:0060350 | endochondral bone morphogenesis | 17/3015 | 0.1233487 | COL2A1/COL3A1/TRIP11/ALPL/HOXA1 | 17 | . |
| GO:0002697 | regulation of immune effector process | 83/3015 | 0.1233487 | TP53BP1/PRKAA1/SOCS5/PTAFR/NOD2 | 83 | . |
| GO:0035710 | CD4-positive, alpha-beta T cell activation | 31/3015 | 0.1233487 | SOCS5/IL18R1/IL6ST/ZC3H12A/CARD1[illegible] | 31 | . |
| GO:0010464 | regulation of mesenchymal cell proliferation | 11/3015 | 0.1233487 | FGFR2/KDR/SOX9/CHRD/BMP4/NFIB/[illegible] | 11 | . |
| GO:0033032 | regulation of myeloid cell apoptotic process | 11/3015 | 0.1233487 | NOD2/CCL5/CDKN2A/ANXA1/SLC7A11 | 11 | . |
| GO:0033627 | cell adhesion mediated by integrin | 23/3015 | 0.1254274 | MMRN1/ITGB1/ITGA6/LIF/SKAP1/FBN | 23 | . |
| GO:0035150 | regulation of tube size | 36/3015 | 0.1257948 | CASR/ITGB1/VEGFA/GRIP2/FGG/ADD3 | 36 | . |
| GO:0033559 | unsaturated fatty acid metabolic process | 28/3015 | 0.1260681 | CYP4A11/CYP2C9/CYP2C8/DECR2/CYP | 28 | . |
| GO:0048515 | spermatid differentiation | 52/3015 | 0.1263262 | BBS4/CFAP58/CATSPER4/CATSPER3/A[illegible] | 52 | . |
| GO:0061008 | hepaticobiliary system development | 35/3015 | 0.1263262 | TNFAIP3/CAD/HPN/CCDC39/PCK1/NOT | 35 | . |
| GO:0033046 | negative regulation of sister chromatid segregation | 15/3015 | 0.1263262 | MAD2L1/XRCC3/USP44/MAD2L1BP/IK | 15 | . |
| GO:0033048 | negative regulation of mitotic sister chromatid segregation | 15/3015 | 0.1263262 | MAD2L1/XRCC3/USP44/MAD2L1BP/IK | 15 | . |
| GO:0045841 | negative regulation of mitotic metaphase/anaphase transition | 15/3015 | 0.1263262 | MAD2L1/XRCC3/USP44/MAD2L1BP/IK | 15 | . |
| GO:2000816 | negative regulation of mitotic sister chromatid separation | 15/3015 | 0.1263262 | MAD2L1/XRCC3/USP44/MAD2L1BP/IK | 15 | . |
| GO:0045444 | fat cell differentiation | 54/3015 | 0.1263262 | ATF5/BBS4/SFRP1/VEGFA/NOC3L/ZC3[illegible] | 54 | . |
| GO:0048246 | macrophage chemotaxis | 13/3015 | 0.1263262 | CCL5/CSF1R/MMP28/NUP85/SAA1/C5 | 13 | . |
| GO:1901532 | regulation of hematopoietic progenitor cell differentiation | 13/3015 | 0.1263262 | VEGFA/NOTCH1/KDR/METTL3/MIXL1/ | 13 | . |
| GO:0001649 | osteoblast differentiation | 56/3015 | 0.1263262 | BMP3/SFRP1/FGFR2/VEGFA/GLI2/IL6S[illegible] | 56 | . |
| GO:0003015 | heart process | 56/3015 | 0.1263262 | CALM3/MEF2A/POPDC2/MDM2/ZC3H | 56 | . |
| GO:0003401 | axis elongation | 10/3015 | 0.1263262 | SFRP1/FGFR2/SOX9/FGF10/BMP4/SFR | 10 | . |
| GO:0021952 | central nervous system projection neuron axonogenesis | 10/3015 | 0.1263262 | ADARB1/NIN/GLI2/SPG11/SZT2/EPHB2 | 10 | . |
| GO:0045742 | positive regulation of epidermal growth factor receptor signaling pathway | 10/3015 | 0.1263262 | RALB/PDE6H/NUP62/AFAP1L2/NEU3/[illegible] | 10 | . |

| | | | | | | |
|---|---|---|---|---|---|---|
| GO:0045948 | positive regulation of translational initiation | 10/3015 | 0.1263262 | CCL5/METTL3/TNF/YTHDF2/YTHDF1/D | 10 | . |
| GO:0098901 | regulation of cardiac muscle cell action potential | 10/3015 | 0.1263262 | CALM3/HCN4/TMEM161B/GJA5/TRPM | 10 | . |
| GO:1901201 | regulation of extracellular matrix assembly | 10/3015 | 0.1263262 | TGFBR1/ANTXR1/NOTCH1/TIE1/SOX9/ | 10 | . |
| GO:1904358 | positive regulation of telomere maintenance via telomere lengthening | 10/3015 | 0.1263262 | HSP90AA1/NEK7/PKIB/HNRNPA2B1/D[illegible] | 10 | . |
| GO:0021953 | central nervous system neuron differentiation | 45/3015 | 0.126737 | ATF5/ADARB1/SFRP1/LHX8/MAPT/NIN | 45 | . |
| GO:0030307 | positive regulation of cell growth | 38/3015 | 0.126737 | DNPH1/SFRP1/MAPT/TGFBR1/HPN/VE | 38 | . |
| GO:0006816 | calcium ion transport | 89/3015 | 0.126737 | CALM3/XCR1/PLPP4/CASR/CACNA1A/[illegible] | 89 | . |
| GO:0046328 | regulation of JNK cascade | 33/3015 | 0.126737 | NOD2/DUSP3/ZMYND11/CYLD/ZNF622 | 33 | . |
| GO:0099173 | postsynapse organization | 53/3015 | 0.126737 | LRFN1/LRRK2/CTTN/PSEN1/NEFH/NEC | 53 | . |
| GO:0031054 | pre-miRNA processing | 7/3015 | 0.126737 | AGO2/HOXB-AS3/DGCR8/AGO4/ADAR | 7 | . |
| GO:0032604 | granulocyte macrophage colony-stimulating factor production | 7/3015 | 0.126737 | CARD9/GJA8/SYK/IL12B/IL1B/CD80/IL1 | 7 | . |
| GO:0032645 | regulation of granulocyte macrophage colony-stimulating factor production | 7/3015 | 0.126737 | CARD9/GJA8/SYK/IL12B/IL1B/CD80/IL1 | 7 | . |
| GO:0033623 | regulation of integrin activation | 7/3015 | 0.126737 | SKAP1/PTGER4/RASIP1/FERMT2/SELP/ | 7 | . |
| GO:0043031 | negative regulation of macrophage activation | 7/3015 | 0.126737 | SYT11/ZC3H12A/PTPRC/BPI/CST7/GRN | 7 | . |
| GO:0045579 | positive regulation of B cell differentiation | 7/3015 | 0.126737 | DDRGK1/SYK/PCID2/NCKAP1L/MMP14 | 7 | . |
| GO:0070920 | regulation of regulatory ncRNA processing | 7/3015 | 0.126737 | HOXB-AS3/DGCR8/BMP4/TGFB1/IL6/T | 7 | . |
| GO:0002244 | hematopoietic progenitor cell differentiation | 32/3015 | 0.127553 | HOXB3/FSTL3/SFRP1/PSEN1/VEGFA/N | 32 | . |
| GO:0032970 | regulation of actin filament-based process | 80/3015 | 0.1275842 | RHPN1/BBS4/SFRP1/KANK3/CSF3/WAS | 80 | . |
| GO:0003091 | renal water homeostasis | 9/3015 | 0.1275842 | CYP4A11/INPP5K/MLLT6/AKR1B1/CYP | 9 | . |
| GO:0009110 | vitamin biosynthetic process | 9/3015 | 0.1275842 | SLC25A19/AKR1B1/CYP2R1/TNF/SLC19 | 9 | . |
| GO:0030220 | platelet formation | 9/3015 | 0.1275842 | TUBB1/CLEC1B/SRF/CASP9/MPL/PRKD | 9 | . |
| GO:0072243 | metanephric nephron epithelium development | 9/3015 | 0.1275842 | PAX8/LIF/LAMB2/SOX9/SLC22A1/WWT | 9 | . |
| GO:0071466 | cellular response to xenobiotic stimulus | 44/3015 | 0.1275842 | FBP1/PRKAA1/CYP2C9/CAD/VAV2/AH[illegible] | 44 | . |
| GO:0008202 | steroid metabolic process | 69/3015 | 0.1282527 | DDX20/PRKAA1/NFE2L1/ATP8B1/CYP2 | 69 | . |
| GO:0071474 | cellular hyperosmotic response | 8/3015 | 0.1289721 | FBP1/SLC2A1/PCK1/ARHGEF2/YBX3/A[illegible] | 8 | . |
| GO:0045667 | regulation of osteoblast differentiation | 36/3015 | 0.1289721 | SFRP1/FGFR2/VEGFA/IL6ST/NOTCH1/[illegible] | 36 | . |
| GO:0007254 | JNK cascade | 40/3015 | 0.1289721 | SH2D3C/CASR/LRRK2/NOD2/DUSP3/Z[illegible] | 40 | . |
| GO:0071331 | cellular response to hexose stimulus | 35/3015 | 0.130459 | CASR/FOXO3/PRKAA1/USF2/PCK1/SRF | 35 | . |
| GO:0001838 | embryonic epithelial tube formation | 28/3015 | 0.130459 | PAX8/BBS4/CELSR1/PTCH1/WDR83/M | 28 | . |
| GO:0043409 | negative regulation of MAPK cascade | 39/3015 | 0.130459 | PPIA/LIF/CSK/DUSP3/ZMYND11/CYLD/ | 39 | . |
| GO:0032309 | icosanoid secretion | 14/3015 | 0.130459 | CYP4A11/SYK/ANXA1/MAP2K6/PLA2R1 | 14 | . |
| GO:0055010 | ventricular cardiac muscle tissue morphogenesis | 14/3015 | 0.130459 | TGFBR1/FGFR2/NOTCH1/MYH7/HAND | 14 | . |
| GO:0048709 | oligodendrocyte differentiation | 27/3015 | 0.130459 | SLC45A3/CLCN2/CSK/NOTCH1/SOX9/[illegible] | 27 | . |
| GO:0046849 | bone remodeling | 23/3015 | 0.130459 | TNFAIP3/SYT7/SFRP1/CSK/SLC4A2/LRR | 23 | . |

| | | | | | | |
|---|---|---|---|---|---|---|
| GO:1905477 | positive regulation of protein localization to membrane | 26/3015 | 0.130459 | ITGB1/PRKCH/ATP2C1/MTCL1/SPTBN1 | 26 | . |
| GO:0050769 | positive regulation of neurogenesis | 53/3015 | 0.130459 | ITGB1/LIF/TSPO/MAPT/CLCN2/NIN/VE | 53 | . |
| GO:1901990 | regulation of mitotic cell cycle phase transition | 75/3015 | 0.130459 | MAD2L1/XRCC3/GML/RPL26/CDC25C/ | 75 | . |
| GO:0090132 | epithelium migration | 25/3015 | 0.130459 | PLCG1/DAB2IP/EPB41L5/SOX9/ENPP2/ | 25 | . |
| GO:0014009 | glial cell proliferation | 17/3015 | 0.130459 | TSPO/PRKCH/NOTCH1/NTN1/SKI/CSF1 | 17 | . |
| GO:0043030 | regulation of macrophage activation | 17/3015 | 0.130459 | SYT11/LRRK2/MYO18A/ZC3H12A/PTP[illegible] | 17 | . |
| GO:0007051 | spindle organization | 45/3015 | 0.130459 | GNAI1/TUBB1/DYNC1H1/CCDC61/TUB | 45 | . |
| GO:0031099 | regeneration | 45/3015 | 0.130459 | TSPO/CAD/LAMB2/SGCA/NOTCH1/BA[illegible] | 45 | . |
| GO:0006470 | protein dephosphorylation | 34/3015 | 0.130459 | PPM1H/PTPN7/CDC25C/DUSP3/PTP4A | 34 | . |
| GO:1903900 | regulation of viral life cycle | 34/3015 | 0.130459 | CNOT7/TMEM39A/BTBD17/ADARB1/P | 34 | . |
| GO:0030168 | platelet activation | 33/3015 | 0.1320163 | MMRN1/PDIA3/PPIA/RAP2B/VAV2/TU | 33 | . |
| GO:0008343 | adult feeding behavior | 5/3015 | 0.1320163 | GHSR/CARTPT/ASIP/USP46/LEP | 5 | . |
| GO:0014820 | tonic smooth muscle contraction | 5/3015 | 0.1320163 | GRIP2/MKKS/EDNRA/CD38/EDN2 | 5 | . |
| GO:0042368 | vitamin D biosynthetic process | 5/3015 | 0.1320163 | CYP2R1/TNF/SNAI2/IFNG/CYP3A4 | 5 | . |
| GO:0060502 | epithelial cell proliferation involved in lung morphogenesis | 5/3015 | 0.1320163 | FGFR2/SOX9/BMP4/NFIB/WNT2 | 5 | . |
| GO:0060628 | regulation of ER to Golgi vesicle-mediated transport | 5/3015 | 0.1320163 | LRRK2/STX18/YIPF5/PGAP1/RINT1 | 5 | . |
| GO:0070562 | regulation of vitamin D receptor signaling pathway | 5/3015 | 0.1320163 | VDR/SNAI2/MED1/KANK2/RXRA | 5 | . |
| GO:1901856 | negative regulation of cellular respiration | 5/3015 | 0.1320163 | PPIF/TNF/ACTN3/RHOA/TRAP1 | 5 | . |
| GO:1902965 | regulation of protein localization to early endosome | 5/3015 | 0.1320163 | VEGFA/DTX3L/EZR/RDX/ROCK2 | 5 | . |
| GO:1902966 | positive regulation of protein localization to early endosome | 5/3015 | 0.1320163 | VEGFA/DTX3L/EZR/RDX/ROCK2 | 5 | . |
| GO:2000104 | negative regulation of DNA-templated DNA replication | 5/3015 | 0.1320163 | SLFN11/CAMSAP3/GMNN/TIMELESS/F | 5 | . |
| GO:1904950 | negative regulation of establishment of protein localization | 32/3015 | 0.1322637 | SFRP1/MAPT/LRRK2/CSK/RHBDF1/INP | 32 | . |
| GO:0060047 | heart contraction | 54/3015 | 0.1322637 | CALM3/MEF2A/POPDC2/MDM2/ZC3H | 54 | . |
| GO:0045453 | bone resorption | 18/3015 | 0.1322637 | TNFAIP3/CSK/SLC4A2/LRRK1/SYK/TRA[illegible] | 18 | . |
| GO:0050688 | regulation of defense response to virus | 18/3015 | 0.1322637 | TNFAIP3/TRIM22/ZC3H12A/AIM2/HSP | 18 | . |
| GO:0007517 | muscle organ development | 75/3015 | 0.1344335 | TLL2/RPL3L/HOXD9/ADARB1/ITGB1/M | 75 | . |
| GO:0051180 | vitamin transport | 15/3015 | 0.1350181 | SLC25A19/SLC2A1/SLC2A8/SLC22A2/S[illegible] | 15 | . |
| GO:0070482 | response to oxygen levels | 73/3015 | 0.1351795 | CYB5R4/CASR/FOXO3/PRKAA1/SFRP1/ | 73 | . |
| GO:0045600 | positive regulation of fat cell differentiation | 19/3015 | 0.1352665 | SFRP1/ZC3H12A/ZBTB16/GDF3/CCDC3 | 19 | . |
| GO:0016055 | Wnt signaling pathway | 94/3015 | 0.1352665 | RNF213/TNFAIP3/APCDD1L/BBS4/FOX | 94 | . |
| GO:0009954 | proximal/distal pattern formation | 11/3015 | 0.1352665 | HOXD9/GLI2/HOXA11/FGF10/DLX1/H[illegible] | 11 | . |
| GO:2000191 | regulation of fatty acid transport | 11/3015 | 0.1352665 | CYP4A11/SYK/PPARA/MAP2K6/PLA2R1 | 11 | . |
| GO:0050796 | regulation of insulin secretion | 39/3015 | 0.1357319 | SYT7/CASR/SFRP1/CCL5/CHGA/CFTR/G | 39 | . |
| GO:0001701 | in utero embryonic development | 81/3015 | 0.1363479 | PLPP4/ITGB1/XAB2/LIF/TGFBR1/UBE2[illegible] | 81 | . |

| | | | | | | |
|---|---|---|---|---|---|---|
| GO:0007015 | actin filament organization | 92/3015 | 0.1365421 | RHPN1/CALD1/TTC17/BBS4/SFRP1/KA | 92 | . |
| GO:0001707 | mesoderm formation | 20/3015 | 0.1366658 | ITGB1/POFUT2/FGFR2/ITGB4/SRF/HOX | 20 | . |
| GO:0007286 | spermatid development | 50/3015 | 0.1366658 | BBS4/CFAP58/CATSPER4/CATSPER3/A[illegible] | 50 | . |
| GO:0007595 | lactation | 13/3015 | 0.1367089 | FOXB1/SOCS2/CAD/VEGFA/USF2/SLC6 | 13 | . |
| GO:0009409 | response to cold | 13/3015 | 0.1367089 | PRKAA1/HSP90AA1/CIDEA/HSPD1/UC[illegible] | 13 | . |
| GO:2001252 | positive regulation of chromosome organization | 28/3015 | 0.1367089 | INO80D/MAD2L1BP/SMC2/UCHL5/HS[illegible] | 28 | . |
| GO:0001889 | liver development | 34/3015 | 0.1372046 | TNFAIP3/CAD/HPN/CCDC39/PCK1/NOT | 34 | . |
| GO:0061572 | actin filament bundle organization | 38/3015 | 0.137279 | RHPN1/CALD1/BBS4/SFRP1/TGFBR1/R | 38 | CALD1 |
| GO:0031397 | negative regulation of protein ubiquitination | 21/3015 | 0.1374168 | TNFAIP3/PPIA/MAD2L1/SPOPL/TSPO/U | 21 | . |
| GO:0090257 | regulation of muscle system process | 54/3015 | 0.1374168 | CALM3/ACACB/MEF2A/FOXO3/PTAFR/ | 54 | . |
| GO:0008630 | intrinsic apoptotic signaling pathway in response to DNA damage | 26/3015 | 0.1374168 | RPL26/HIPK1/MOAP1/BCL2A1/MSH6/[illegible] | 26 | . |
| GO:0110020 | regulation of actomyosin structure organization | 26/3015 | 0.1374168 | RHPN1/BBS4/SFRP1/TGFBR1/RHPN2/T | 26 | . |
| GO:0060562 | epithelial tube morphogenesis | 68/3015 | 0.1374168 | PAX8/BBS4/CASR/GREB1L/CELSR1/FG[illegible] | 68 | . |
| GO:0034109 | homotypic cell-cell adhesion | 25/3015 | 0.1374168 | MMRN1/PDIA3/PPIA/RAP2B/TUBB1/F[illegible] | 25 | . |
| GO:0051607 | defense response to virus | 66/3015 | 0.1374168 | CNOT7/TNFAIP3/ADARB1/TRIM22/SLF | 66 | . |
| GO:0002088 | lens development in camera-type eye | 23/3015 | 0.1374168 | TGFBR1/LCTL/HIPK1/NECTIN3/VIM/SK | 23 | . |
| GO:0051591 | response to cAMP | 23/3015 | 0.1374168 | FBP1/PTAFR/AKAP7/PCK1/HMGCS2/IN | 23 | . |
| GO:0071103 | DNA conformation change | 23/3015 | 0.1374168 | RFC2/TDRD3/MCM9/RFC3/TOP1MT/C | 23 | . |
| GO:0015837 | amine transport | 24/3015 | 0.1374168 | ITGB1/SYT11/SLC43A2/PSEN1/SLC43A | 24 | . |
| GO:0045621 | positive regulation of lymphocyte differentiation | 32/3015 | 0.1400104 | FOXO3/SOCS5/GLI2/PCK1/CYLD/ZBTB1 | 32 | . |
| GO:0016054 | organic acid catabolic process | 53/3015 | 0.1401728 | ACACB/SESN2/CYP4A11/ALDH1L1/PCK | 53 | . |
| GO:0046395 | carboxylic acid catabolic process | 53/3015 | 0.1401728 | ACACB/SESN2/CYP4A11/ALDH1L1/PCK | 53 | . |
| GO:0060441 | epithelial tube branching involved in lung morphogenesis | 10/3015 | 0.1406018 | CELSR1/FGFR2/SOX9/FGF10/BMP4/W[illegible] | 10 | . |
| GO:0048754 | branching morphogenesis of an epithelial tube | 36/3015 | 0.1407157 | PAX8/CASR/GREB1L/CELSR1/FGFR2/P[illegible] | 36 | . |
| GO:0043603 | amide metabolic process | 93/3015 | 0.1413428 | ST8SIA3/ACACB/PRKAA1/CYP2C9/PCSK | 93 | . |
| GO:0030073 | insulin secretion | 45/3015 | 0.1422765 | SNX19/SYT7/CYB5R4/CASR/SFRP1/IL1[illegible] | 45 | . |
| GO:0010453 | regulation of cell fate commitment | 14/3015 | 0.1428872 | SOSTDC1/GDF3/CHD4/BRD4/BMP4/PA | 14 | . |
| GO:2000516 | positive regulation of CD4-positive, alpha-beta T cell activation | 14/3015 | 0.1428872 | SOCS5/CARD11/BRD4/ANXA1/IL12B/C | 14 | . |
| GO:1903038 | negative regulation of leukocyte cell-cell adhesion | 35/3015 | 0.1428872 | SOCS5/TIGIT/DUSP3/SCGB1A1/ZC3H12 | 35 | . |
| GO:0006805 | xenobiotic metabolic process | 30/3015 | 0.1428872 | CYP2C9/CAD/AHRR/N6AMT1/CYP2C8/ | 30 | . |
| GO:0060070 | canonical Wnt signaling pathway | 68/3015 | 0.1428872 | FOXO3/SFRP1/LRRK2/CSNK1G3/TMEM | 68 | . |
| GO:0006887 | exocytosis | 73/3015 | 0.1439015 | SNX19/SYT6/SYT7/PTAFR/STXBP5/SYT1 | 73 | . |
| GO:0048511 | rhythmic process | 62/3015 | 0.1439015 | ATF5/PROKR2/FOXO3/PRKAA1/FBXL3/ | 62 | . |
| GO:2000630 | positive regulation of miRNA metabolic process | 18/3015 | 0.1439015 | FOXO3/MYOCD/ZC3H12A/SRF/SMAD1 | 18 | . |

| | | | | | | |
|---|---|---|---|---|---|---|
| GO:0008380 | RNA splicing | 95/3015 | 0.1439015 | DAZAP1/DDX20/CELF5/HOXB-AS3/ZC3[illegible] | 95 | . |
| GO:0006904 | vesicle docking involved in exocytosis | 12/3015 | 0.1439015 | RALB/VTI1B/CFTR/STXBP2/EXOC1/UN[illegible] | 12 | . |
| GO:0009595 | detection of biotic stimulus | 12/3015 | 0.1439015 | CLEC6A/TSPO/NOD2/LY96/PGLYRP4/C[illegible] | 12 | . |
| GO:0016049 | cell growth | 96/3015 | 0.1439015 | DNPH1/FBP1/ITGB1/SPAG9/SOCS2/SF[illegible] | 96 | . |
| GO:0019627 | urea metabolic process | 6/3015 | 0.1439015 | CYP2C9/SLC25A2/ARG2/ASS1/AGMAT/[illegible] | 6 | . |
| GO:0032725 | positive regulation of granulocyte macrophage colony-stimulating factor pro[illegible] | 6/3015 | 0.1439015 | CARD9/SYK/IL12B/IL1B/CD80/IL17D | 6 | . |
| GO:0035970 | peptidyl-threonine dephosphorylation | 6/3015 | 0.1439015 | PPM1B/DUSP1/PDP1/DUSP10/DUSP5/[illegible] | 6 | . |
| GO:0046500 | S-adenosylmethionine metabolic process | 6/3015 | 0.1439015 | MAT2A/BHMT2/AHCYL2/MAT1A/AHCY[illegible] | 6 | . |
| GO:0070141 | response to UV-A | 6/3015 | 0.1439015 | MME/AKT1/MMP9/MMP3/MMP2/PP[illegible] | 6 | . |
| GO:1901653 | cellular response to peptide | 6/3015 | 0.1439015 | CASR/KLF11/AKT1/IRS2/NPR2/KLF15 | 6 | . |
| GO:1904321 | response to forskolin | 6/3015 | 0.1439015 | GNAI1/CFTR/ADCY5/ADCY6/SLC5A5/F[illegible] | 6 | . |
| GO:1904322 | cellular response to forskolin | 6/3015 | 0.1439015 | GNAI1/CFTR/ADCY5/ADCY6/SLC5A5/F[illegible] | 6 | . |
| GO:1905666 | regulation of protein localization to endosome | 6/3015 | 0.1439015 | VEGFA/ABHD17C/DTX3L/EZR/RDX/RO[illegible] | 6 | . |
| GO:0022038 | corpus callosum development | 9/3015 | 0.1439015 | NIN/SZT2/EPHB2/RTN4R/KCNA1/RYK/[illegible] | 9 | . |
| GO:0045624 | positive regulation of T-helper cell differentiation | 9/3015 | 0.1439015 | SOCS5/BRD4/ANXA1/IL12B/SHB/MALT[illegible] | 9 | . |
| GO:0072576 | liver morphogenesis | 9/3015 | 0.1439015 | TNFAIP3/HPN/CPB2/TNF/FBXW7/PTN/[illegible] | 9 | . |
| GO:0001654 | eye development | 82/3015 | 0.1445971 | BBS4/FBN1/TTLL5/RPGRIP1/CLCN2/TG[illegible] | 82 | . |
| GO:0002699 | positive regulation of immune effector process | 57/3015 | 0.1451723 | TP53BP1/PRKAA1/SOCS5/PTAFR/NOD[illegible] | 57 | . |
| GO:1901987 | regulation of cell cycle phase transition | 94/3015 | 0.1451723 | ATF5/TP53BP1/MAD2L1/XRCC3/GML/[illegible] | 94 | . |
| GO:0032526 | response to retinoic acid | 26/3015 | 0.1451723 | FGFR2/WNT8B/PCK1/PTCH1/TIE1/SOX[illegible] | 26 | . |
| GO:0033135 | regulation of peptidyl-serine phosphorylation | 20/3015 | 0.1451723 | LIF/INPP5K/RAF1/EIF4G1/SFRP2/CREB[illegible] | 20 | . |
| GO:0045669 | positive regulation of osteoblast differentiation | 20/3015 | 0.1451723 | VEGFA/IL6ST/SMAD1/BMP4/SFRP2/W[illegible] | 20 | . |
| GO:1902100 | negative regulation of metaphase/anaphase transition of cell cycle | 15/3015 | 0.1456092 | MAD2L1/XRCC3/USP44/MAD2L1BP/IK[illegible] | 15 | . |
| GO:1905819 | negative regulation of chromosome separation | 15/3015 | 0.1456092 | MAD2L1/XRCC3/USP44/MAD2L1BP/IK[illegible] | 15 | . |
| GO:2001237 | negative regulation of extrinsic apoptotic signaling pathway | 25/3015 | 0.1456401 | TNFAIP3/ITGA6/TGFBR1/CTTN/FAIM/F[illegible] | 25 | . |
| GO:0001843 | neural tube closure | 21/3015 | 0.1457758 | BBS4/CELSR1/PTCH1/WDR83/MTHFD1[illegible] | 21 | . |
| GO:0044773 | mitotic DNA damage checkpoint signaling | 22/3015 | 0.1462623 | GML/RPL26/CHEK1/MDM2/MDC1/PLK[illegible] | 22 | . |
| GO:0022408 | negative regulation of cell-cell adhesion | 45/3015 | 0.1462623 | SOCS5/TIGIT/IL1RN/DUSP3/VEGFA/SC[illegible] | 45 | . |
| GO:0032303 | regulation of icosanoid secretion | 8/3015 | 0.1467542 | CYP4A11/SYK/MAP2K6/PLA2R1/TNFSF[illegible] | 8 | . |
| GO:0033630 | positive regulation of cell adhesion mediated by integrin | 8/3015 | 0.1467542 | LIF/SKAP1/CCL5/SYK/SFRP2/NCKAP1L/[illegible] | 8 | . |
| GO:0072234 | metanephric nephron tubule development | 8/3015 | 0.1467542 | PAX8/LIF/SOX9/SLC22A1/WWTR1/PAX[illegible] | 8 | . |
| GO:1900242 | regulation of synaptic vesicle endocytosis | 8/3015 | 0.1467542 | SYT7/SYT11/LRRK2/BTBD9/ACTG1/DG[illegible] | 8 | . |
| GO:0044706 | multi-multicellular organism process | 47/3015 | 0.1471556 | DAZAP1/AGO2/PTAFR/LIF/SYDE1/CAD/[illegible] | 47 | . |
| GO:0034112 | positive regulation of homotypic cell-cell adhesion | 7/3015 | 0.1471556 | MMRN1/CCL5/IL6ST/JAK1/TNFSF11/E[illegible] | 7 | . |

| | | | | | | |
|---|---|---|---|---|---|---|
| GO:0098696 | regulation of neurotransmitter receptor localization to postsynaptic speciali | 7/3015 | 0.1471556 | TRAF6/CACNA2D2/GHSR/DAG1/HRAS/ | 7 | . |
| GO:0110096 | cellular response to aldehyde | 7/3015 | 0.1471556 | RDH12/SCNN1G/SCNN1D/RDH11/TGF[illegible] | 7 | . |
| GO:1900744 | regulation of p38MAPK cascade | 13/3015 | 0.1504 | VEGFA/ZC3H12A/CYLD/DAB2IP/DUSP1 | 13 | . |
| GO:0032869 | cellular response to insulin stimulus | 46/3015 | 0.1511097 | ECHDC3/FBP1/PRKAA1/SLC2A8/PCK1/ | 46 | . |
| GO:0071383 | cellular response to steroid hormone stimulus | 46/3015 | 0.1511097 | FOXO3/SFRP1/PCK1/HMGCS2/SCGB2A | 46 | . |
| GO:0110053 | regulation of actin filament organization | 57/3015 | 0.1511097 | RHPN1/BBS4/SFRP1/KANK3/CSF3/WAS | 57 | . |
| GO:0042058 | regulation of epidermal growth factor receptor signaling pathway | 18/3015 | 0.1578448 | SOCS5/RALB/DUSP3/PSEN1/RHBDF1/D | 18 | . |
| GO:0002709 | regulation of T cell mediated immunity | 26/3015 | 0.1582147 | PRKAA1/NOD2/IL18R1/PTPRC/LILRB4/ | 26 | . |
| GO:0006509 | membrane protein ectodomain proteolysis | 14/3015 | 0.1583012 | PSEN1/PTPN3/PACSIN3/ADAM19/TNF/ | 14 | . |
| GO:0007094 | mitotic spindle assembly checkpoint signaling | 14/3015 | 0.1583012 | MAD2L1/XRCC3/USP44/MAD2L1BP/IK | 14 | . |
| GO:0035850 | epithelial cell differentiation involved in kidney development | 14/3015 | 0.1583012 | PAX8/LIF/LAMB2/NOTCH1/WWTR1/ED | 14 | . |
| GO:0042088 | T-helper 1 type immune response | 14/3015 | 0.1583012 | SOCS5/IL18R1/LEF1/TRAF6/ANXA1/IL3 | 14 | . |
| GO:0042149 | cellular response to glucose starvation | 14/3015 | 0.1583012 | FOXO3/PRKAA1/SESN2/SLC2A1/ZC3H1 | 14 | . |
| GO:0071173 | spindle assembly checkpoint signaling | 14/3015 | 0.1583012 | MAD2L1/XRCC3/USP44/MAD2L1BP/IK | 14 | . |
| GO:0071174 | mitotic spindle checkpoint signaling | 14/3015 | 0.1583012 | MAD2L1/XRCC3/USP44/MAD2L1BP/IK | 14 | . |
| GO:1901874 | negative regulation of post-translational protein modification | 24/3015 | 0.1593718 | TNFAIP3/PPIA/MAD2L1/SPOPL/TSPO/U | 24 | . |
| GO:1902807 | negative regulation of cell cycle G1/S phase transition | 24/3015 | 0.1593718 | GML/RPL26/APBB1/MDM2/SLFN11/FA | 24 | . |
| GO:0048332 | mesoderm morphogenesis | 20/3015 | 0.1596639 | ITGB1/POFUT2/FGFR2/ITGB4/SRF/HOX | 20 | . |
| GO:0140694 | non-membrane-bounded organelle assembly | 84/3015 | 0.1596976 | RNF213/CNOT7/CEP85/ITGB1/AGO2/[illegible] | 84 | . |
| GO:0071901 | negative regulation of protein serine/threonine kinase activity | 21/3015 | 0.1596976 | TNFAIP3/MYOCD/PRKCH/DAB2IP/INPP | 21 | . |
| GO:2000142 | regulation of DNA-templated transcription initiation | 21/3015 | 0.1596976 | MED13/MED9/MED24/SRF/ZNF451/M | 21 | . |
| GO:0071347 | cellular response to interleukin-1 | 22/3015 | 0.1596976 | SFRP1/IL1RN/FGG/CCL5/ZC3H12A/PCK | 22 | . |
| GO:0030878 | thyroid gland development | 10/3015 | 0.1606265 | HOXB3/PAX8/CGA/TUBB1/SRF/HIPK2/ | 10 | . |
| GO:0051291 | protein heterooligomerization | 10/3015 | 0.1606265 | MAT2A/CALHM1/CALHM3/ZNF777/ZN | 10 | . |
| GO:1901186 | positive regulation of ERBB signaling pathway | 10/3015 | 0.1606265 | RALB/PDE6H/NUP62/AFAP1L2/NEU3/T | 10 | . |
| GO:1903055 | positive regulation of extracellular matrix organization | 10/3015 | 0.1606265 | TGFBR1/SOX9/CPB2/DAG1/TGFB1/DD[illegible] | 10 | . |
| GO:0002685 | regulation of leukocyte migration | 50/3015 | 0.1616787 | FPR2/PTAFR/NOD2/CCR1/VEGFA/CCL5 | 50 | . |
| GO:0033028 | myeloid cell apoptotic process | 12/3015 | 0.1621818 | NOD2/CCL5/CDKN2A/ANXA1/SLC7A11 | 12 | . |
| GO:0031214 | biomineral tissue development | 40/3015 | 0.1621818 | FGFR2/CCR1/SLC4A2/NOTCH1/SRGN/A | 40 | . |
| GO:0002703 | regulation of leukocyte mediated immunity | 54/3015 | 0.1621818 | TP53BP1/PRKAA1/PTAFR/NOD2/IL18R | 54 | . |
| GO:0051985 | negative regulation of chromosome segregation | 15/3015 | 0.1625415 | MAD2L1/XRCC3/USP44/MAD2L1BP/IK | 15 | . |
| GO:0072538 | T-helper 17 type immune response | 15/3015 | 0.1625415 | CLEC6A/IL6ST/ZC3H12A/NOTCH1/CAR | 15 | . |
| GO:0071706 | tumor necrosis factor superfamily cytokine production | 42/3015 | 0.1648503 | TNFAIP3/PTAFR/IL37/SYT11/TSPO/LRR | 42 | . |
| GO:1903555 | regulation of tumor necrosis factor superfamily cytokine production | 42/3015 | 0.1648503 | TNFAIP3/PTAFR/IL37/SYT11/TSPO/LRR | 42 | . |

| | | | | | | |
|---|---|---|---|---|---|---|
| GO:0009117 | nucleotide metabolic process | 97/3015 | 0.1654887 | PRPS1L1/DERA/DNPH1/FBP1/ADPGK/[illegible] | 97 | . |
| GO:0045862 | positive regulation of proteolysis | 66/3015 | 0.166916 | MEFV/ATXN3/SOCS5/MAPT/LRRK2/HP | 66 | . |
| GO:0006403 | RNA localization | 44/3015 | 0.1669885 | ZC3H3/KIF5C/PARP11/FLOT1/NUP214/ | 44 | . |
| GO:0002381 | immunoglobulin production involved in immunoglobulin-mediated immune | 16/3015 | 0.1670366 | TP53BP1/PMS2/PTPRC/MSH6/HSPD1/ | 16 | . |
| GO:0150063 | visual system development | 82/3015 | 0.1670366 | BBS4/FBN1/TTLL5/RPGRIP1/CLCN2/TG | 82 | . |
| GO:0007162 | negative regulation of cell adhesion | 64/3015 | 0.1675204 | SOCS5/TIGIT/IL1RN/DUSP3/VEGFA/SC[illegible] | 64 | . |
| GO:0000375 | RNA splicing, via transesterification reactions | 69/3015 | 0.1680209 | DAZAP1/DDX20/CELF5/XAB2/MFAP1/S | 69 | . |
| GO:0032640 | tumor necrosis factor production | 41/3015 | 0.1680209 | TNFAIP3/PTAFR/IL37/SYT11/TSPO/LRR | 41 | . |
| GO:0032680 | regulation of tumor necrosis factor production | 41/3015 | 0.1680209 | TNFAIP3/PTAFR/IL37/SYT11/TSPO/LRR | 41 | . |
| GO:0031023 | microtubule organizing center organization | 35/3015 | 0.1680981 | ATF5/CEP85/BBS4/XRCC3/RANBP1/NI[illegible] | 35 | . |
| GO:0031960 | response to corticosteroid | 35/3015 | 0.1680981 | FOXO3/PTAFR/IL1RN/GLB1/CAD/SCGB | 35 | . |
| GO:0030856 | regulation of epithelial cell differentiation | 38/3015 | 0.1684129 | PAX8/NFE2L1/LIF/VEGFA/PRKCH/EXTL | 38 | . |
| GO:0035458 | cellular response to interferon-beta | 9/3015 | 0.1684129 | AIM2/CAPN2/CDC34/CAMK2A/PYHIN1 | 9 | . |
| GO:0036344 | platelet morphogenesis | 9/3015 | 0.1684129 | TUBB1/CLEC1B/SRF/CASP9/MPL/PRKD | 9 | . |
| GO:0045662 | negative regulation of myoblast differentiation | 9/3015 | 0.1684129 | NOTCH1/SOSTDC1/SOX9/GDF3/BMP4/ | 9 | . |
| GO:0051953 | negative regulation of amine transport | 9/3015 | 0.1684129 | SYT11/SLC43A2/SLC43A1/CHGA/ARL6[illegible] | 9 | . |
| GO:0060343 | trabecula formation | 9/3015 | 0.1684129 | SFRP1/VEGFA/SRF/TEK/COL1A1/EGLN[illegible] | 9 | . |
| GO:0046824 | positive regulation of nucleocytoplasmic transport | 17/3015 | 0.1684129 | PSEN1/MDM2/ZC3H12A/HSP90AA1/M | 17 | . |
| GO:0071548 | response to dexamethasone | 13/3015 | 0.1691025 | FOXO3/PTAFR/PCK1/USP8/GHSR/CAS[illegible] | 13 | . |
| GO:0044703 | multi-organism reproductive process | 45/3015 | 0.1697047 | DAZAP1/AGO2/PTAFR/LIF/SYDE1/CAD/ | 45 | . |
| GO:0030953 | astral microtubule organization | 5/3015 | 0.1697047 | EZR/CENPJ/CLASP1/CEP120/DLG1 | 5 | . |
| GO:0032060 | bleb assembly | 5/3015 | 0.1697047 | EMP3/PMP22/ANLN/LPAR3/ROCK1 | 5 | . |
| GO:0038063 | collagen-activated tyrosine kinase receptor signaling pathway | 5/3015 | 0.1697047 | COL4A2/SYK/UBASH3B/COL1A1/DDR2 | 5 | COL4A2 |
| GO:0048241 | epinephrine transport | 5/3015 | 0.1697047 | SLC22A3/VIP/SLC22A2/CARTPT/SLC22A | 5 | . |
| GO:0071492 | cellular response to UV-A | 5/3015 | 0.1697047 | MME/MMP9/MMP3/MMP2/PPID | 5 | . |
| GO:0090085 | regulation of protein deubiquitination | 5/3015 | 0.1697047 | ZC3H12A/TRIM21/TANK/TNIP1/ITCH | 5 | . |
| GO:0097267 | omega-hydroxylase P450 pathway | 5/3015 | 0.1697047 | CYP4A11/CYP2C9/CYP2C8/CYP2C19/CY | 5 | . |
| GO:2000625 | regulation of miRNA catabolic process | 5/3015 | 0.1697047 | ZC3H12A/MALAT1/HOTTIP/NEAT1/LIN | 5 | . |
| GO:2000672 | negative regulation of motor neuron apoptotic process | 5/3015 | 0.1697047 | RHOA/MAP2K4/VPS54/ROCK1/MAP3K | 5 | . |
| GO:0021954 | central nervous system neuron development | 23/3015 | 0.1697921 | ATF5/ADARB1/LHX8/MAPT/NIN/FGFR2 | 23 | . |
| GO:0051865 | protein autoubiquitination | 19/3015 | 0.170013 | RNF213/KLHL24/LTN1/LRRK2/UBE2B/A | 19 | . |
| GO:0060260 | regulation of transcription initiation by RNA polymerase II | 19/3015 | 0.170013 | MED13/MED9/MED24/SRF/ZNF451/M | 19 | . |
| GO:0018210 | peptidyl-threonine modification | 22/3015 | 0.170013 | CALM3/LRRK2/CAD/CHEK1/INPP5K/PP | 22 | . |
| GO:2000134 | negative regulation of G1/S transition of mitotic cell cycle | 22/3015 | 0.170013 | GML/RPL26/MDM2/SLFN11/FAM107A | 22 | . |

| | | | | | | |
|---|---|---|---|---|---|---|
| GO:0035023 | regulation of Rho protein signal transduction | 21/3015 | 0.1701277 | ARHGDIA/ITGB1/FLOT1/COL3A1/ARHG | 21 | . |
| GO:2000514 | regulation of CD4-positive, alpha-beta T cell activation | 21/3015 | 0.1701277 | SOCS5/ZC3H12A/CARD11/BRD4/ANXA | 21 | . |
| GO:0034405 | response to fluid shear stress | 11/3015 | 0.1704245 | SOCS5/TGFB3/AKT1/TGFB1/NFE2L2/S[illegible] | 11 | . |
| GO:0072655 | establishment of protein localization to mitochondrion | 29/3015 | 0.1707337 | PITRM1/PRKAA1/TSPO/MAPT/LRRK2/[illegible] | 29 | . |
| GO:0006631 | fatty acid metabolic process | 80/3015 | 0.1714894 | ECHDC3/ACACB/PRKAA1/SESN2/CYP4A | 80 | . |
| GO:0030216 | keratinocyte differentiation | 39/3015 | 0.1714894 | KRT80/PRKCH/EXTL3/NOTCH1/FOXN1/ | 39 | . |
| GO:0003254 | regulation of membrane depolarization | 14/3015 | 0.1728414 | TSPO/LRRK2/CLCN2/KDR/PTPN3/SCN3 | 14 | . |
| GO:0022602 | ovulation cycle process | 14/3015 | 0.1728414 | FOXO3/CGA/TGFB3/NOTCH1/MAP2K6 | 14 | . |
| GO:0031577 | spindle checkpoint signaling | 14/3015 | 0.1728414 | MAD2L1/XRCC3/USP44/MAD2L1BP/IK | 14 | . |
| GO:0090329 | regulation of DNA-templated DNA replication | 14/3015 | 0.1728414 | RFC2/RFC3/SLFN11/MCM4/CAMSAP3/ | 14 | . |
| GO:0071305 | cellular response to vitamin D | 8/3015 | 0.1730748 | CASR/SFRP1/VDR/SNAI2/MED1/KANK2 | 8 | . |
| GO:0071359 | cellular response to dsRNA | 8/3015 | 0.1730748 | RALB/FLOT1/MAVS/IFIT1/DHX9/MUL1 | 8 | . |
| GO:1900151 | regulation of nuclear-transcribed mRNA catabolic process, deadenylation-de | 8/3015 | 0.1730748 | CNOT7/AGO2/TNRC6B/DHX36/PABPC1 | 8 | . |
| GO:0007565 | female pregnancy | 41/3015 | 0.1731689 | DAZAP1/AGO2/LIF/SYDE1/CAD/VEGFA | 41 | . |
| GO:0044242 | cellular lipid catabolic process | 50/3015 | 0.1733538 | PNPLA6/ACACB/SESN2/CYP4A11/GLB1 | 50 | . |
| GO:0060560 | developmental growth involved in morphogenesis | 50/3015 | 0.1733538 | ITGB1/SPAG9/SFRP1/WASF1/MAPT/N[illegible] | 50 | . |
| GO:0098876 | vesicle-mediated transport to the plasma membrane | 35/3015 | 0.1737725 | DENND1A/SYS1/STXBP5/CSK/CPLX1/G | 35 | . |
| GO:0000377 | RNA splicing, via transesterification reactions with bulged adenosine as nucl | 68/3015 | 0.1737725 | DAZAP1/DDX20/CELF5/XAB2/MFAP1/S | 68 | . |
| GO:0000398 | mRNA splicing, via spliceosome | 68/3015 | 0.1737725 | DAZAP1/DDX20/CELF5/XAB2/MFAP1/S | 68 | . |
| GO:0048477 | oogenesis | 27/3015 | 0.1737725 | DDX20/FOXO3/ANG/PAQR8/METTL3/[illegible] | 27 | . |
| GO:1901890 | positive regulation of cell junction assembly | 26/3015 | 0.1737725 | SFRP1/VEGFA/FLOT1/KDR/EPB41L5/C[illegible] | 26 | . |
| GO:0007189 | adenylate cyclase-activating G protein-coupled receptor signaling pathway | 40/3015 | 0.1737725 | GNAL/CNR2/GPR161/CALCB/CRHR1/V | 40 | . |
| GO:0010883 | regulation of lipid storage | 15/3015 | 0.1737725 | ACACB/ZC3H12A/PPARA/PLIN2/CIDEA/ | 15 | . |
| GO:0021872 | forebrain generation of neurons | 15/3015 | 0.1737725 | LHX8/FGFR2/LHX5/OGDH/METTL3/LE[illegible] | 15 | . |
| GO:0050678 | regulation of epithelial cell proliferation | 80/3015 | 0.1737725 | TNFAIP3/SFRP1/AKT3/TGFBR1/FGFR2/ | 80 | . |
| GO:0002430 | complement receptor mediated signaling pathway | 6/3015 | 0.1737725 | FPR2/CR1/C5AR1/FPR3/GPR33/FPR1 | 6 | . |
| GO:0003376 | sphingosine-1-phosphate receptor signaling pathway | 6/3015 | 0.1737725 | EZR/S1PR5/SPHK1/AKT1/PIK3CB/S1PR | 6 | . |
| GO:0021694 | cerebellar Purkinje cell layer formation | 6/3015 | 0.1737725 | LHX5/HERC1/TTLL1/CEND1/AGTPBP1/ | 6 | . |
| GO:0032688 | negative regulation of interferon-beta production | 6/3015 | 0.1737725 | REL/PPM1B/TRAIP/NMI/CACTIN/SIRPA | 6 | . |
| GO:0038065 | collagen-activated signaling pathway | 6/3015 | 0.1737725 | COL4A2/SYK/UBASH3B/COL1A1/ITGA1 | 6 | . |
| GO:0043201 | response to L-leucine | 6/3015 | 0.1737725 | SESN2/RRAGD/KLHL22/PDX1/UBR1/SE | 6 | . |
| GO:0044725 | epigenetic programming in the zygotic pronuclei | 6/3015 | 0.1737725 | DCAF13/AXIN1/ASIP/TET3/DNMT3L/D[illegible] | 6 | . |
| GO:0045117 | azole transmembrane transport | 6/3015 | 0.1737725 | SLC25A19/SLC22A2/SLC47A1/SLC22A1 | 6 | . |
| GO:0051956 | negative regulation of amino acid transport | 6/3015 | 0.1737725 | SLC43A2/SLC43A1/ARL6IP5/TNF/LEP/T | 6 | . |

| | | | | | | |
|---|---|---|---|---|---|---|
| GO:0097531 | mast cell migration | 6/3015 | 0.1737725 | VEGFA/CHGA/RIN3/STAT5B/PGF/RABG | 6 | . |
| GO:1901203 | positive regulation of extracellular matrix assembly | 6/3015 | 0.1737725 | TGFBR1/SOX9/DAG1/TGFB1/CLASP1/[illegible] | 6 | . |
| GO:2000671 | regulation of motor neuron apoptotic process | 6/3015 | 0.1737725 | RHOA/MAP2K4/VPS54/ROCK1/MAP3K | 6 | . |
| GO:0016137 | glycoside metabolic process | 7/3015 | 0.1737725 | AKR7A2/AKR1C4/AKR1B1/CBR4/AKR1[illegible] | 7 | . |
| GO:0021692 | cerebellar Purkinje cell layer morphogenesis | 7/3015 | 0.1737725 | LHX5/HERC1/TTLL1/SPTBN2/CEND1/A[illegible] | 7 | . |
| GO:0030812 | negative regulation of nucleotide catabolic process | 7/3015 | 0.1737725 | FBP1/GIT1/TRIM63/PPARA/ACTN3/PR[illegible] | 7 | . |
| GO:0033122 | negative regulation of purine nucleotide catabolic process | 7/3015 | 0.1737725 | FBP1/GIT1/TRIM63/PPARA/ACTN3/PR[illegible] | 7 | . |
| GO:0045820 | negative regulation of glycolytic process | 7/3015 | 0.1737725 | FBP1/GIT1/TRIM63/PPARA/ACTN3/PR[illegible] | 7 | . |
| GO:0098543 | detection of other organism | 7/3015 | 0.1737725 | CLEC6A/NOD2/PGLYRP4/CD1D/PGLYR | 7 | . |
| GO:0090130 | tissue migration | 25/3015 | 0.1744267 | PLCG1/DAB2IP/EPB41L5/SOX9/ENPP2/ | 25 | . |
| GO:1902107 | positive regulation of leukocyte differentiation | 42/3015 | 0.1744267 | FOXO3/SOCS5/LIF/CCR1/GLI2/PCK1/CY | 42 | . |
| GO:1903708 | positive regulation of hemopoiesis | 42/3015 | 0.1744267 | FOXO3/SOCS5/LIF/CCR1/GLI2/PCK1/CY | 42 | . |
| GO:0030279 | negative regulation of ossification | 12/3015 | 0.1754121 | SFRP1/CCR1/NOTCH1/KREMEN2/SRGN | 12 | . |
| GO:0007623 | circadian rhythm | 44/3015 | 0.1757137 | ATF5/PROKR2/PRKAA1/FBXL3/USP7/H | 44 | . |
| GO:0009749 | response to glucose | 44/3015 | 0.1757137 | CASR/FOXO3/PRKAA1/SESN2/USF2/EX | 44 | . |
| GO:0038066 | p38MAPK cascade | 16/3015 | 0.1757137 | VEGFA/ZC3H12A/CYLD/DAB2IP/MAP2[illegible] | 16 | . |
| GO:0006721 | terpenoid metabolic process | 24/3015 | 0.1758643 | ADH1C/CYP2C9/AKR1B15/CYP2C8/HM | 24 | . |
| GO:0009895 | negative regulation of catabolic process | 73/3015 | 0.175997 | TMEM39A/FBP1/ACACB/PRKAA1/MAD | 73 | . |
| GO:0007271 | synaptic transmission, cholinergic | 10/3015 | 0.1763689 | LYPD1/CHRNB3/CHRNB2/CHRNB1/RIC | 10 | . |
| GO:0060603 | mammary gland duct morphogenesis | 10/3015 | 0.1763689 | FGFR2/PTCH1/NTN1/SOSTDC1/CSF1R/ | 10 | . |
| GO:1900368 | regulation of post-transcriptional gene silencing by regulatory ncRNA | 10/3015 | 0.1763689 | HOXB-AS3/DGCR8/BMP4/MAEL/TGFB1 | 10 | . |
| GO:1902042 | negative regulation of extrinsic apoptotic signaling pathway via death doma | 10/3015 | 0.1763689 | TNFAIP3/FAIM/FGG/ARHGEF2/RAF1/S | 10 | . |
| GO:0010717 | regulation of epithelial to mesenchymal transition | 29/3015 | 0.1763689 | SFRP1/POFUT2/TGFBR1/HPN/VEGFA/T | 29 | . |
| GO:0010811 | positive regulation of cell-substrate adhesion | 29/3015 | 0.1763689 | SFRP1/ITGA6/SKAP1/VEGFA/FGG/KDR/ | 29 | . |
| GO:0030166 | proteoglycan biosynthetic process | 17/3015 | 0.1770421 | B4GALT7/EXTL3/EXTL1/EXTL2/CHST13 | 17 | . |
| GO:2000144 | positive regulation of DNA-templated transcription initiation | 18/3015 | 0.178753 | MED13/MED9/MED24/SRF/MDC1/DHX | 18 | . |
| GO:0006937 | regulation of muscle contraction | 38/3015 | 0.178753 | CALM3/PTAFR/MYOCD/CTTN/ZC3H12A | 38 | . |
| GO:0032008 | positive regulation of TOR signaling | 19/3015 | 0.178753 | MAT2A/SESN2/AKT3/RRAGD/LAMTOR | 19 | . |
| GO:0032206 | positive regulation of telomere maintenance | 19/3015 | 0.178753 | INO80D/UCHL5/HSP90AA1/NEK7/PKIB | 19 | . |
| GO:0046635 | positive regulation of alpha-beta T cell activation | 19/3015 | 0.178753 | SOCS5/ZBTB16/PTPRC/CARD11/LILRB4 | 19 | . |
| GO:0045685 | regulation of glial cell differentiation | 20/3015 | 0.178753 | LIF/SLC45A3/CLCN2/IL6ST/NOTCH1/M | 20 | . |
| GO:1903828 | negative regulation of protein localization | 47/3015 | 0.1806821 | SFRP1/LYPD1/MAPT/LRRK2/CSK/RHBD | 47 | . |
| GO:0006739 | NADP metabolic process | 13/3015 | 0.1819303 | DERA/ACACB/ALDH1L1/NUDT13/MDH | 13 | . |
| GO:0070555 | response to interleukin-1 | 27/3015 | 0.1819303 | SFRP1/IL1RN/FGG/CCL5/ZC3H12A/PCK | 27 | . |

| | | | | | | |
|---|---|---|---|---|---|---|
| GO:0090263 | positive regulation of canonical Wnt signaling pathway | 27/3015 | 0.1819303 | SFRP1/LRRK2/CSNK1G3/TMEM9/ADG[illegible] | 27 | . |
| GO:0042113 | B cell activation | 58/3015 | 0.1833028 | TNFAIP3/TP53BP1/ITGB1/SFRP1/GAPT | 58 | . |
| GO:0032963 | collagen metabolic process | 26/3015 | 0.1852482 | ITGB1/VIPAS39/TGFB3/NOTCH1/VIM/[illegible] | 26 | . |
| GO:0006066 | alcohol metabolic process | 72/3015 | 0.1869032 | PRKAA1/PTAFR/ADH1C/NFE2L1/CYP2[illegible] | 72 | . |
| GO:0055123 | digestive system development | 33/3015 | 0.1869032 | SFRP1/MYOCD/FGFR2/WDR19/GLI2/T[illegible] | 33 | . |
| GO:0071333 | cellular response to glucose stimulus | 33/3015 | 0.1869032 | CASR/FOXO3/PRKAA1/USF2/PCK1/SRF | 33 | . |
| GO:0008542 | visual learning | 14/3015 | 0.1869032 | FOXB1/ITGB1/NPS/SLC7A11/TANC1/C[illegible] | 14 | . |
| GO:1903747 | regulation of establishment of protein localization to mitochondrion | 14/3015 | 0.1869032 | PRKAA1/MAPT/LRRK2/CDKN2A/NMT1 | 14 | . |
| GO:1904262 | negative regulation of TORC1 signaling | 14/3015 | 0.1869032 | ATXN3/PRKAA1/SESN2/NPRL3/USP7/U | 14 | . |
| GO:0006972 | hyperosmotic response | 9/3015 | 0.1869032 | FBP1/SLC2A1/PCK1/ARHGEF2/YBX3/A[illegible] | 9 | . |
| GO:0019359 | nicotinamide nucleotide biosynthetic process | 9/3015 | 0.1869032 | KMO/SLC5A8/NMNAT2/NADK2/NAMP | 9 | . |
| GO:0019363 | pyridine nucleotide biosynthetic process | 9/3015 | 0.1869032 | KMO/SLC5A8/NMNAT2/NADK2/NAMP | 9 | . |
| GO:0071549 | cellular response to dexamethasone stimulus | 9/3015 | 0.1869032 | PCK1/USP8/CASP9/NR3C1/TGFB1/FBX | 9 | . |
| GO:0072207 | metanephric epithelium development | 9/3015 | 0.1869032 | PAX8/LIF/LAMB2/SOX9/SLC22A1/WW[illegible] | 9 | . |
| GO:1900543 | negative regulation of purine nucleotide metabolic process | 9/3015 | 0.1869032 | FBP1/TSPO/GIT1/TRIM63/PPARA/ACT[illegible] | 9 | . |
| GO:1902473 | regulation of protein localization to synapse | 9/3015 | 0.1869032 | MAPT/TRAF6/CACNA2D2/GHSR/DAG1/ | 9 | . |
| GO:0007431 | salivary gland development | 11/3015 | 0.1869032 | CLCN2/FGFR2/TFCP2L1/TGFB3/FGF10/ | 11 | . |
| GO:0010770 | positive regulation of cell morphogenesis | 11/3015 | 0.1869032 | CDKL3/CUX2/EPHB2/DHX36/CAMK2B/ | 11 | . |
| GO:0021955 | central nervous system neuron axonogenesis | 11/3015 | 0.1869032 | ADARB1/NIN/GLI2/SPG11/SZT2/EPHB2 | 11 | . |
| GO:0022616 | DNA strand elongation | 11/3015 | 0.1869032 | INO80D/RFC3/DCLRE1B/UCHL5/LIG1/[illegible] | 11 | . |
| GO:0034110 | regulation of homotypic cell-cell adhesion | 11/3015 | 0.1869032 | MMRN1/CCL5/IL6ST/SYK/JAK1/UBASH | 11 | . |
| GO:0048265 | response to pain | 11/3015 | 0.1869032 | TSPO/ATAT1/GJA4/CAPN2/AKT1/RET/[illegible] | 11 | . |
| GO:0006413 | translational initiation | 29/3015 | 0.1872043 | AGO2/EIF4H/CCL5/DHX33/MTFMT/PD | 29 | . |
| GO:0008016 | regulation of heart contraction | 45/3015 | 0.1877534 | CALM3/MEF2A/POPDC2/MDM2/ZC3H | 45 | . |
| GO:0070372 | regulation of ERK1 and ERK2 cascade | 60/3015 | 0.1882661 | FPR2/CASR/LIF/HCRTR1/CSK/FGFR2/N[illegible] | 60 | . |
| GO:1903825 | organic acid transmembrane transport | 35/3015 | 0.1886751 | ITGB1/ACACB/SLC13A2/SLC43A2/PSEN | 35 | . |
| GO:0030857 | negative regulation of epithelial cell differentiation | 15/3015 | 0.1886751 | VEGFA/EXTL3/NOTCH1/SOX9/GDF3/F[illegible] | 15 | . |
| GO:0030865 | cortical cytoskeleton organization | 15/3015 | 0.1886751 | FMNL2/FMNL1/ANLN/EZR/TNF/NCKA[illegible] | 15 | . |
| GO:0046638 | positive regulation of alpha-beta T cell differentiation | 15/3015 | 0.1886751 | SOCS5/ZBTB16/LILRB4/SYK/BRD4/ANX | 15 | . |
| GO:1904645 | response to amyloid-beta | 15/3015 | 0.1886751 | FPR2/FOXO3/CACNA1A/PSEN1/SYK/E[illegible] | 15 | . |
| GO:0006022 | aminoglycan metabolic process | 28/3015 | 0.1898323 | GLB1/B4GALT7/HPSE/PGLYRP4/CHST1 | 28 | . |
| GO:0045582 | positive regulation of T cell differentiation | 28/3015 | 0.1898323 | FOXO3/SOCS5/GLI2/PCK1/CYLD/ZBTB1 | 28 | . |
| GO:0044774 | mitotic DNA integrity checkpoint signaling | 22/3015 | 0.1905477 | GML/RPL26/CHEK1/MDM2/MDC1/PLK | 22 | . |
| GO:0042692 | muscle cell differentiation | 84/3015 | 0.1905477 | RPL3L/ITGB1/SPAG9/MEF2A/MYOM3/ | 84 | . |

| | | | | | | |
|---|---|---|---|---|---|---|
| GO:0000209 | protein polyubiquitination | 54/3015 | 0.1905477 | RNF213/TNFAIP3/PPIA/TRIM22/UBE2H | 54 | . |
| GO:0046173 | polyol biosynthetic process | 16/3015 | 0.1905477 | PTAFR/PPIP5K1/PCK1/ACER1/IMPA1/[illegible] | 16 | . |
| GO:0060612 | adipose tissue development | 16/3015 | 0.1905477 | BBS4/CASR/PRKAA1/HMGCS2/UMODL | 16 | . |
| GO:0050810 | regulation of steroid biosynthetic process | 21/3015 | 0.1905477 | DDX20/PRKAA1/CGA/TSPO/CLCN2/GN | 21 | . |
| GO:0045637 | regulation of myeloid cell differentiation | 46/3015 | 0.1905477 | FSTL3/FOXO3/SFRP1/PURB/LIF/CSF3/[illegible] | 46 | . |
| GO:0001655 | urogenital system development | 17/3015 | 0.1905477 | PAX8/FOXB1/SFRP1/FGFR2/NOTCH1/[illegible] | 17 | . |
| GO:0002931 | response to ischemia | 17/3015 | 0.1905477 | CASR/RCAN1/CSF1R/MAP2K6/PPIF/CA | 17 | . |
| GO:0006767 | water-soluble vitamin metabolic process | 17/3015 | 0.1905477 | SLC25A19/SLC2A1/ERO1A/ALPL/AKR1[illegible] | 17 | . |
| GO:0006893 | Golgi to plasma membrane transport | 17/3015 | 0.1905477 | SYS1/STXBP5/CSK/CCDC93/ATP2C1/SP | 17 | . |
| GO:0008631 | intrinsic apoptotic signaling pathway in response to oxidative stress | 17/3015 | 0.1905477 | PPIA/ZNF622/ARL6IP5/SOD2/TRAP1/M | 17 | . |
| GO:0045428 | regulation of nitric oxide biosynthetic process | 17/3015 | 0.1905477 | TSPO/ZC3H12A/HSP90AA1/INSR/TNF/S | 17 | . |
| GO:0045682 | regulation of epidermis development | 17/3015 | 0.1905477 | PRKCH/EXTL3/NOTCH1/PTCH1/GDF3/[illegible] | 17 | . |
| GO:0061951 | establishment of protein localization to plasma membrane | 17/3015 | 0.1905477 | SYS1/CSK/GRIP2/SCARB2/ATP2C1/NE[illegible] | 17 | . |
| GO:0006766 | vitamin metabolic process | 27/3015 | 0.1905477 | SLC25A19/GGCX/SLC2A1/ERO1A/ALPL/ | 27 | . |
| GO:0099072 | regulation of postsynaptic membrane neurotransmitter receptor levels | 27/3015 | 0.1905477 | CPT1C/PPP3R1/CPLX1/GRIP2/MDM2/[illegible] | 27 | . |
| GO:0002429 | immune response-activating cell surface receptor signaling pathway | 67/3015 | 0.1912241 | TNFAIP3/FPR2/ELF1/PLPP4/CLEC6A/SK | 67 | . |
| GO:1903034 | regulation of response to wounding | 39/3015 | 0.1912241 | TNFAIP3/MMRN1/ITGB1/FGG/HPSE/EX | 39 | . |
| GO:0014044 | Schwann cell development | 12/3015 | 0.1924474 | PPP3R1/LAMB2/ITGB4/SKI/CNTNAP1/[illegible] | 12 | . |
| GO:0043001 | Golgi to plasma membrane protein transport | 12/3015 | 0.1924474 | SYS1/CSK/ATP2C1/SPTBN1/RAB10/VA[illegible] | 12 | . |
| GO:0045429 | positive regulation of nitric oxide biosynthetic process | 12/3015 | 0.1924474 | HSP90AA1/INSR/TNF/SOD2/TLR6/AKT1 | 12 | . |
| GO:0045454 | cell redox homeostasis | 12/3015 | 0.1924474 | NFE2L1/GIT1/ERO1A/BOLA3/TXNRD1/ | 12 | . |
| GO:0006865 | amino acid transport | 36/3015 | 0.1924474 | ITGB1/SLC43A2/PSEN1/SLC25A2/SLC43 | 36 | . |
| GO:0033674 | positive regulation of kinase activity | 53/3015 | 0.1924474 | CALM3/PPIA/RALB/MAPT/LRRK2/FBN1 | 53 | . |
| GO:0051962 | positive regulation of nervous system development | 60/3015 | 0.1924474 | ITGB1/LIF/TSPO/MAPT/CLCN2/NIN/VE | 60 | . |
| GO:0014902 | myotube differentiation | 30/3015 | 0.1924474 | RPL3L/ITGB1/PLD3/MYOCD/SMYD1/S[illegible] | 30 | . |
| GO:1903557 | positive regulation of tumor necrosis factor superfamily cytokine production | 26/3015 | 0.1924474 | PTAFR/LRRK2/NOD2/PSEN1/LY96/PTP | 26 | . |
| GO:0006925 | inflammatory cell apoptotic process | 8/3015 | 0.193012 | NOD2/CCL5/CDKN2A/ANXA1/SLC7A11 | 8 | . |
| GO:0042659 | regulation of cell fate specification | 8/3015 | 0.193012 | CHD4/PAX6/SFRP2/CHD3/GATAD2A/M | 8 | . |
| GO:0060339 | negative regulation of type I interferon-mediated signaling pathway | 8/3015 | 0.193012 | CNOT7/METTL3/MAVS/TTLL12/YTHDF | 8 | . |
| GO:0071294 | cellular response to zinc ion | 8/3015 | 0.193012 | TSPO/MT1E/MT1F/MT1H/MT1A/MT1[illegible] | 8 | . |
| GO:0072170 | metanephric tubule development | 8/3015 | 0.193012 | PAX8/LIF/SOX9/SLC22A1/WWTR1/PAX | 8 | . |
| GO:0090266 | regulation of mitotic cell cycle spindle assembly checkpoint | 8/3015 | 0.193012 | MAD2L1/XRCC3/USP44/MAD2L1BP/DU | 8 | . |
| GO:1903504 | regulation of mitotic spindle checkpoint | 8/3015 | 0.193012 | MAD2L1/XRCC3/USP44/MAD2L1BP/DU | 8 | . |
| GO:2000810 | regulation of bicellular tight junction assembly | 8/3015 | 0.193012 | PRKCH/TNF/SNAI2/PRKACA/ROCK1/N[illegible] | 8 | . |

| | | | | | | |
|---|---|---|---|---|---|---|
| GO:0002532 | production of molecular mediator involved in inflammatory response | 25/3015 | 0.1943758 | MEFV/PLD3/NOD2/VAMP8/EXTL3/ZC3 | 25 | . |
| GO:0045639 | positive regulation of myeloid cell differentiation | 25/3015 | 0.1943758 | FOXO3/LIF/CSF3/CCR1/THPO/LEF1/TR[illegible] | 25 | . |
| GO:0072006 | nephron development | 35/3015 | 0.1957396 | PAX8/GREB1L/LIF/PLCE1/LAMB2/VEG[illegible] | 35 | . |
| GO:0048880 | sensory system development | 82/3015 | 0.1957396 | BBS4/FBN1/TTLL5/RPGRIP1/CLCN2/TG | 82 | . |
| GO:0015850 | organic hydroxy compound transport | 59/3015 | 0.1957396 | SLC22A3/SYT7/ACACB/ATP8B1/SYT11/ | 59 | . |
| GO:0006979 | response to oxidative stress | 79/3015 | 0.1957396 | TNFAIP3/FOXO3/PRKAA1/PPIA/SESN2/ | 79 | . |
| GO:0002230 | positive regulation of defense response to virus by host | 10/3015 | 0.1957396 | TRIM22/ZC3H12A/AIM2/HSP90AA1/M | 10 | . |
| GO:0015813 | L-glutamate transmembrane transport | 10/3015 | 0.1957396 | ITGB1/PSEN1/SLC25A13/SLC3A1/ARL6 | 10 | . |
| GO:0031571 | mitotic G1 DNA damage checkpoint signaling | 10/3015 | 0.1957396 | GML/RPL26/MDM2/PLK2/PIDD1/DGKZ | 10 | . |
| GO:0044819 | mitotic G1/S transition checkpoint signaling | 10/3015 | 0.1957396 | GML/RPL26/MDM2/PLK2/PIDD1/DGKZ | 10 | . |
| GO:0048710 | regulation of astrocyte differentiation | 10/3015 | 0.1957396 | LIF/IL6ST/NOTCH1/MAG/TTBK1/GPR3[illegible] | 10 | . |
| GO:0060147 | regulation of post-transcriptional gene silencing | 10/3015 | 0.1957396 | HOXB-AS3/DGCR8/BMP4/MAEL/TGFB[illegible] | 10 | . |
| GO:0007020 | microtubule nucleation | 13/3015 | 0.1957396 | NIN/GIT1/TUBGCP4/HAUS6/CENPJ/TU | 13 | . |
| GO:0010824 | regulation of centrosome duplication | 13/3015 | 0.1957396 | XRCC3/NUP62/PLK2/CHORDC1/PLK4/[illegible] | 13 | . |
| GO:0032892 | positive regulation of organic acid transport | 13/3015 | 0.1957396 | ITGB1/CYP4A11/PSEN1/MAP2K6/PLA2 | 13 | . |
| GO:0019915 | lipid storage | 23/3015 | 0.1988003 | RNF213/ACACB/LDAH/ZC3H12A/PPAR[illegible] | 23 | . |
| GO:0007266 | Rho protein signal transduction | 31/3015 | 0.199378 | ARHGDIA/ITGB1/CELSR1/LRRK2/FLOT1 | 31 | . |
| GO:0010043 | response to zinc ion | 14/3015 | 0.199378 | TSPO/MT1E/MT1F/SLC30A2/MT1H/S[illegible] | 14 | . |
| GO:0036230 | granulocyte activation | 14/3015 | 0.199378 | PTAFR/CCL5/ENPP3/SYK/ANXA1/GRN/ | 14 | . |
| GO:0098926 | postsynaptic signal transduction | 14/3015 | 0.199378 | LYPD1/CHRNB3/RGS10/GNAQ/CHRNB[illegible] | 14 | . |
| GO:0002523 | leukocyte migration involved in inflammatory response | 7/3015 | 0.199378 | TNF/CCR6/SLAMF1/TRIM55/ALOX5/PT | 7 | . |
| GO:0006670 | sphingosine metabolic process | 7/3015 | 0.199378 | ACER1/SPHK1/SPTLC2/SPTSSA/PLPP1/[illegible] | 7 | . |
| GO:0032305 | positive regulation of icosanoid secretion | 7/3015 | 0.199378 | CYP4A11/MAP2K6/PLA2R1/TNFSF11/I[illegible] | 7 | . |
| GO:0032634 | interleukin-5 production | 7/3015 | 0.199378 | SCGB1A1/LEF1/LILRB4/IL33/IL1RAP/P[illegible] | 7 | . |
| GO:0032674 | regulation of interleukin-5 production | 7/3015 | 0.199378 | SCGB1A1/LEF1/LILRB4/IL33/IL1RAP/P[illegible] | 7 | . |
| GO:0045618 | positive regulation of keratinocyte differentiation | 7/3015 | 0.199378 | PRKCH/NOTCH1/VDR/ALOX15B/MED1 | 7 | . |
| GO:0051447 | negative regulation of meiotic cell cycle | 7/3015 | 0.199378 | LIF/DUSP1/PKMYT1/NANOS2/SYCP2L/ | 7 | . |
| GO:0060602 | branch elongation of an epithelium | 7/3015 | 0.199378 | FGFR2/SOX9/FGF10/BMP4/TGFB1/ME | 7 | . |
| GO:0061003 | positive regulation of dendritic spine morphogenesis | 7/3015 | 0.199378 | CUX2/EPHB2/DHX36/CAMK2B/DBN1/[illegible] | 7 | . |
| GO:0010508 | positive regulation of autophagy | 36/3015 | 0.199378 | MEFV/FOXO3/PRKAA1/SESN2/NPRL3/[illegible] | 36 | . |
| GO:0014020 | primary neural tube formation | 21/3015 | 0.199378 | BBS4/CELSR1/PTCH1/WDR83/MTHFD1 | 21 | . |
| GO:0014074 | response to purine-containing compound | 33/3015 | 0.199378 | FBP1/PRKAA1/PTAFR/AKAP7/CAD/CH[illegible] | 33 | . |
| GO:0050714 | positive regulation of protein secretion | 33/3015 | 0.199378 | CASR/PPIA/APBB1/TGFB3/MYO18A/F[illegible] | 33 | . |
| GO:0051384 | response to glucocorticoid | 30/3015 | 0.199378 | FOXO3/PTAFR/IL1RN/GLB1/CAD/SCGB | 30 | . |

| | | | | | | |
|---|---|---|---|---|---|---|
| GO:0001776 | leukocyte homeostasis | 26/3015 | 0.199378 | TNFAIP3/BBS4/GAPT/AIM2/TNFSF13B/ | 26 | . |
| GO:0016032 | viral process | 87/3015 | 0.199378 | VPS37A/CNOT7/TMEM39A/BTBD17/A | 87 | . |
| GO:0034612 | response to tumor necrosis factor | 50/3015 | 0.199378 | TNFAIP3/TRAF1/FOXO3/SFRP1/HIPK1/ | 50 | . |
| GO:0010965 | regulation of mitotic sister chromatid separation | 16/3015 | 0.199378 | MAD2L1/XRCC3/USP44/MAD2L1BP/IK | 16 | . |
| GO:0043370 | regulation of CD4-positive, alpha-beta T cell differentiation | 16/3015 | 0.199378 | SOCS5/ZC3H12A/BRD4/ANXA1/IL12B/[illegible] | 16 | . |
| GO:1905517 | macrophage migration | 16/3015 | 0.199378 | CCL5/CSF1R/MMP28/NUP85/SAA1/C5 | 16 | . |
| GO:0070527 | platelet aggregation | 19/3015 | 0.199378 | MMRN1/PDIA3/PPIA/RAP2B/TUBB1/F[illegible] | 19 | . |
| GO:0000050 | urea cycle | 5/3015 | 0.199378 | SLC25A2/ARG2/ASS1/AGMAT/CEBPA | 5 | . |
| GO:0007406 | negative regulation of neuroblast proliferation | 5/3015 | 0.199378 | PAX6/VAX1/TGFB1/NF1/PTN | 5 | . |
| GO:0014889 | muscle atrophy | 5/3015 | 0.199378 | FOXO3/TRIM63/GATM/ACTN3/MSTN | 5 | . |
| GO:0035022 | positive regulation of Rac protein signal transduction | 5/3015 | 0.199378 | TEK/CRK/FNTA/PIK3CB/LRP4 | 5 | . |
| GO:0042797 | tRNA transcription by RNA polymerase III | 5/3015 | 0.199378 | GTF3C3/POLR2F/GTF3C5/POLR3E/GTF | 5 | . |
| GO:0043589 | skin morphogenesis | 5/3015 | 0.199378 | ITGA6/PSEN1/ITGB4/SRF/COL1A1 | 5 | . |
| GO:0045906 | negative regulation of vasoconstriction | 5/3015 | 0.199378 | ITGB1/LEP/BMPR2/ITGA9/MMP2 | 5 | . |
| GO:0060148 | positive regulation of post-transcriptional gene silencing | 5/3015 | 0.199378 | DGCR8/BMP4/TGFB1/TIAL1/TRUB1 | 5 | . |
| GO:0070200 | establishment of protein localization to telomere | 5/3015 | 0.199378 | USP7/CCT6A/TCP1/SPDYA/TERF1 | 5 | . |
| GO:0070327 | thyroid hormone transport | 5/3015 | 0.199378 | TUBB1/SLCO4A1/SLC17A4/SLCO1C1/C | 5 | . |
| GO:0071233 | cellular response to L-leucine | 5/3015 | 0.199378 | SESN2/RRAGD/KLHL22/UBR1/SESN1 | 5 | . |
| GO:0071476 | cellular hypotonic response | 5/3015 | 0.199378 | FBP1/TSPO/CLCN2/PCK1/OXSR1 | 5 | . |
| GO:0072182 | regulation of nephron tubule epithelial cell differentiation | 5/3015 | 0.199378 | PAX8/LIF/WWTR1/PAX2/STAT1 | 5 | . |
| GO:1900370 | positive regulation of post-transcriptional gene silencing by RNA | 5/3015 | 0.199378 | DGCR8/BMP4/TGFB1/TIAL1/TRUB1 | 5 | . |
| GO:1905165 | regulation of lysosomal protein catabolic process | 5/3015 | 0.199378 | MFSD8/USP8/GGA3/LRP1/ATP13A2 | 5 | . |
| GO:1990253 | cellular response to leucine starvation | 5/3015 | 0.199378 | SESN2/RRAGD/ATF2/SAR1B/SESN1 | 5 | . |
| GO:2000637 | positive regulation of miRNA-mediated gene silencing | 5/3015 | 0.199378 | DGCR8/BMP4/TGFB1/TIAL1/TRUB1 | 5 | . |
| GO:0048705 | skeletal system morphogenesis | 48/3015 | 0.199378 | HOXB3/HOXB2/HOXD9/SFRP1/RIPPLY2 | 48 | . |
| GO:0030199 | collagen fibril organization | 18/3015 | 0.199378 | TLL2/VIPAS39/DPT/TGFBR1/P4HA1/C[illegible] | 18 | . |
| GO:0071356 | cellular response to tumor necrosis factor | 46/3015 | 0.199378 | TNFAIP3/TRAF1/FOXO3/SFRP1/HIPK1/ | 46 | . |
| GO:0008207 | C21-steroid hormone metabolic process | 11/3015 | 0.199378 | TSPO/CLCN2/HSD3B2/AKR1C4/AKR1B1 | 11 | . |
| GO:0043372 | positive regulation of CD4-positive, alpha-beta T cell differentiation | 11/3015 | 0.199378 | SOCS5/BRD4/ANXA1/IL12B/SHB/NCKA | 11 | . |
| GO:0048854 | brain morphogenesis | 11/3015 | 0.199378 | BBS4/FOXO3/AKT3/PSEN1/UCHL5/MK | 11 | . |
| GO:2000316 | regulation of T-helper 17 type immune response | 11/3015 | 0.199378 | CLEC6A/ZC3H12A/CARD9/EPHB2/BRD4 | 11 | . |
| GO:0007613 | memory | 29/3015 | 0.199378 | SYT11/MAPT/PSEN1/SPG11/RCAN1/S[illegible] | 29 | . |
| GO:0010226 | response to lithium ion | 6/3015 | 0.199378 | SLC13A2/ADCY7/IMPA2/XRCC4/LIG4/[illegible] | 6 | . |
| GO:0010958 | regulation of amino acid import across plasma membrane | 6/3015 | 0.199378 | ITGB1/SLC43A2/PSEN1/SLC43A1/ARL6 | 6 | . |

| | | | | | | |
|---|---|---|---|---|---|---|
| GO:0016045 | detection of bacterium | 6/3015 | 0.199378 | NOD2/PGLYRP4/CD1D/PGLYRP3/TLR6/ | 6 | . |
| GO:0032354 | response to follicle-stimulating hormone | 6/3015 | 0.199378 | NOTCH1/GHSR/EDNRA/SRD5A2/EPHA[illegible] | 6 | . |
| GO:1903789 | regulation of amino acid transmembrane transport | 6/3015 | 0.199378 | ITGB1/SLC43A2/PSEN1/SLC43A1/ARL6 | 6 | . |
| GO:1903909 | regulation of receptor clustering | 6/3015 | 0.199378 | ZDHHC2/SLC7A11/CRK/FNTA/FRRS1L/[illegible] | 6 | . |
| GO:2000696 | regulation of epithelial cell differentiation involved in kidney development | 6/3015 | 0.199378 | PAX8/LIF/WWTR1/PAX2/MMP9/STAT1 | 6 | . |
| GO:0032760 | positive regulation of tumor necrosis factor production | 25/3015 | 0.1996665 | PTAFR/LRRK2/NOD2/PSEN1/LY96/PTP | 25 | . |

**Supplementary Table 5. SNP by CVRF score interaction results for AD for variants in the candidate genes and corresponding cis-eQTL associations in the ROSMAP dorsolateral prefrontal cortex.**
Direction: sign of the interaction effect for the effect allele in each cohort, in the order WHICAP NHW, NACC NHW, ROSMAP, ADNI, HABS-HD NHW, WHICAP AA, NACC AA, HABS-HD AA, WHICAP Hispanic, NOMAS, HABS-HD Hispanic.

| | | | | | | | AD ~ SNP x CVRF | | | | | eQTL | | | |
|---|---|---|---|---|---|---|---|---|---|---|---|---|---|---|---|
| **Gene** | **SNP** | **chr** | **pos** | **Effect allele** | **Non-effect allele** | **Effect allele frequency** | **b** | **se** | $p_{Meta}$ | **Direction** | **HetPVal** | **b** | **se** | **t** | **p** |
| COL4A2 | rs35096048 | 13 | 111062076 | g | a | 0.2723 | -0.0763 | 0.018 | 0.0000 | --+-?--??-? | 0.06789 | -0.0003 | 0.0330 | -0.0077 | 0.9939 |
| COL4A2 | rs34402154 | 13 | 111060819 | t | c | 0.2505 | 0.0763 | 0.018 | 0.0000 | ++-+?++??+? | 0.07752 | 0.0033 | 0.0333 | 0.1004 | 0.9201 |
| COL4A2 | rs7140025 | 13 | 111064152 | a | g | 0.2602 | 0.0747 | 0.018 | 0.0000 | ++-+?++??+? | 0.08027 | 0.0067 | 0.0332 | 0.2029 | 0.8393 |
| COL4A2 | rs7328731 | 13 | 111056994 | a | g | 0.2216 | -0.0793 | 0.019 | 0.0000 | +-+-?--??-? | 0.1011 | -0.0288 | 0.0344 | -0.8364 | 0.4033 |
| COL4A2 | rs34992019 | 13 | 111053007 | g | a | 0.2216 | -0.0793 | 0.019 | 0.0000 | +-+-?--??-? | 0.08371 | -0.0292 | 0.0344 | -0.8474 | 0.3971 |
| COL4A2 | rs4773182 | 13 | 111064734 | c | t | 0.268 | 0.0771 | 0.019 | 0.0000 | ++-+?+???+? | 0.00538 | 0.0013 | 0.0330 | 0.0406 | 0.9676 |
| COL4A2 | rs12853693 | 13 | 111055619 | c | a | 0.2201 | -0.0712 | 0.018 | 0.0000 | +-+-?--?--? | 0.0871 | -0.0288 | 0.0344 | -0.8364 | 0.4033 |
| COL4A2 | rs4773178 | 13 | 111061088 | a | c | 0.2638 | 0.0666 | 0.017 | 0.0001 | ++-+?++?++? | 0.03612 | 0.0035 | 0.0327 | 0.1074 | 0.9145 |
| COL4A2 | rs4773177 | 13 | 111060764 | t | c | 0.2632 | -0.071 | 0.018 | 0.0001 | --+-?--??-? | 0.02681 | -0.0016 | 0.0324 | -0.0500 | 0.9601 |
| COL4A2 | rs7316939 | 13 | 111072585 | g | c | 0.3147 | 0.0645 | 0.017 | 0.0001 | ++-+?-+??+? | 0.01794 | 0.0097 | 0.0321 | 0.3021 | 0.7627 |
| COL4A2 | rs7320498 | 13 | 111068319 | a | g | 0.2638 | -0.0669 | 0.018 | 0.0002 | --+-?+-??-? | 0.063 | -0.0048 | 0.0338 | -0.1428 | 0.8865 |
| COL4A2 | rs7983374 | 13 | 111050321 | c | t | 0.2206 | -0.0695 | 0.019 | 0.0002 | +-+-?--??-? | 0.1065 | -0.0354 | 0.0349 | -1.0122 | 0.3119 |
| COL4A2 | rs4773174 | 13 | 111041530 | t | c | 0.2361 | 0.0675 | 0.019 | 0.0003 | -+-+?++??+? | 0.01489 | 0.0182 | 0.0362 | 0.5033 | 0.6150 |
| COL4A2 | rs9583489 | 13 | 111032833 | t | c | 0.2882 | 0.062 | 0.017 | 0.0003 | -+-+?++??+? | 0.088 | 0.0168 | 0.0322 | 0.5232 | 0.6010 |
| COL4A2 | rs11838776 | 13 | 111040681 | a | g | 0.2812 | 0.0623 | 0.017 | 0.0004 | -+-+?++??+? | 0.01362 | 0.0081 | 0.0320 | 0.2546 | 0.7991 |
| COL4A2 | rs55940034 | 13 | 111043309 | g | a | 0.2997 | 0.0606 | 0.017 | 0.0004 | -+-+?++??+? | 0.01086 | 0.0172 | 0.0317 | 0.5434 | 0.5870 |
| COL4A2 | rs6492267 | 13 | 111069437 | c | t | 0.266 | -0.0624 | 0.018 | 0.0004 | --+-?--??-? | 0.0261 | -0.0027 | 0.0332 | -0.0813 | 0.9352 |
| COL4A2 | rs2149067 | 13 | 111062324 | a | g | 0.3596 | 0.0573 | 0.016 | 0.0004 | ++-+?++??+? | 0.02762 | 0.0256 | 0.0297 | 0.8598 | 0.3902 |
| COL4A2 | rs2391825 | 13 | 111035483 | a | g | 0.2886 | 0.0606 | 0.017 | 0.0005 | -+-+?++??+? | 0.08754 | 0.0131 | 0.0327 | 0.4011 | 0.6885 |
| COL4A2 | rs56687994 | 13 | 111062701 | a | c | 0.3188 | 0.0572 | 0.017 | 0.0006 | ++-+?++?-+? | 0.02202 | 0.0002 | 0.0334 | 0.0074 | 0.9941 |
| COL4A2 | rs9588175 | 13 | 111119957 | c | t | 0.3821 | 0.0546 | 0.016 | 0.0007 | ++-+?-+??++ | 0.3346 | 0.0205 | 0.0284 | 0.7212 | 0.4711 |
| COL4A2 | rs9521747 | 13 | 111060205 | c | t | 0.3705 | 0.0485 | 0.016 | 0.0026 | ++-++++??+? | 0.01099 | 0.0282 | 0.0292 | 0.9662 | 0.3344 |
| COL4A2 | rs9301454 | 13 | 111060181 | t | c | 0.3587 | 0.0529 | 0.016 | 0.0011 | ++-+?++??+? | 0.0137 | 0.0313 | 0.0292 | 1.0741 | 0.2832 |
| COL4A2 | rs9284253 | 13 | 111060146 | a | g | 0.3586 | 0.0526 | 0.016 | 0.0011 | ++-+?++??+? | 0.01422 | 0.0313 | 0.0292 | 1.0741 | 0.2832 |
| COL4A2 | rs1927342 | 13 | 111054111 | t | c | 0.2839 | -0.0565 | 0.018 | 0.0012 | +-+-?-+??-? | 0.01662 | -0.0284 | 0.0329 | -0.8631 | 0.3884 |

| | | | | | | | | | | | | | | | |
|---|---|---|---|---|---|---|---|---|---|---|---|---|---|---|---|
| COL4A2 | rs35190216 | 13 | 111066495 | t | c | 0.1885 | 0.0662 | 0.021 | 0.0014 | ++-+?-+??+? | 0.07803 | 0.0085 | 0.0377 | 0.2261 | 0.8212 |
| COL4A2 | rs11619427 | 13 | 111060475 | g | a | 0.3726 | 0.0509 | 0.016 | 0.0015 | ++-+?+++?+? | 0.04522 | 0.0308 | 0.0292 | 1.0568 | 0.2910 |
| COL4A2 | rs4283091 | 13 | 111055888 | a | c | 0.2877 | -0.05 | 0.016 | 0.0020 | +-+-?-+?--? | 0.01819 | -0.0235 | 0.0332 | -0.7078 | 0.4794 |
| COL4A2 | rs4771676 | 13 | 111060503 | g | a | 0.3721 | 0.0486 | 0.016 | 0.0025 | ++-+?++??+? | 0.05521 | 0.0308 | 0.0292 | 1.0568 | 0.2910 |
| COL4A2 | rs11619430 | 13 | 111060509 | g | c | 0.3721 | 0.0486 | 0.016 | 0.0025 | ++-+?++??+? | 0.05906 | 0.0311 | 0.0291 | 1.0668 | 0.2865 |
| COL4A2 | rs11619425 | 13 | 111060438 | g | a | 0.3719 | 0.0484 | 0.016 | 0.0027 | ++-+?++??+? | 0.05028 | 0.0313 | 0.0292 | 1.0741 | 0.2832 |
| COL4A2 | rs72657980 | 13 | 111134385 | g | a | 0.1291 | -0.2248 | 0.078 | 0.0040 | -?-??-????? | 0.3774 | -0.0259 | 0.0432 | -0.5994 | 0.5491 |
| COL4A2 | rs9555691 | 13 | 111014165 | a | c | 0.1708 | 0.0565 | 0.02 | 0.0044 | -+++?-+?++? | 0.6663 | 0.0269 | 0.0375 | 0.7163 | 0.4741 |
| COL4A2 | rs4390462 | 13 | 111070665 | c | t | 0.4454 | 0.0454 | 0.016 | 0.0045 | ++-+?++??+? | 0.06857 | 0.0335 | 0.0296 | 1.1321 | 0.2580 |
| COL4A2 | rs7318742 | 13 | 111060369 | a | g | 0.3463 | -0.0929 | 0.033 | 0.0054 | -?+-?--??-? | 0.01057 | -0.0099 | 0.0338 | -0.2926 | 0.7700 |
| COL4A2 | rs9521751 | 13 | 111069203 | c | t | 0.4459 | 0.043 | 0.016 | 0.0068 | ++-++++??+- | 0.07386 | 0.0349 | 0.0294 | 1.1859 | 0.2361 |
| COL4A2 | rs11838637 | 13 | 111029923 | a | g | 0.3467 | 0.0457 | 0.016 | 0.0052 | ++--?++??+? | 0.09701 | 0.0336 | 0.0300 | 1.1217 | 0.2624 |
| COL4A2 | rs7995370 | 13 | 111118948 | t | c | 0.1607 | 0.059 | 0.022 | 0.0070 | ++++?-+??+? | 0.7516 | 0.0548 | 0.0376 | 1.4593 | 0.1450 |
| COL4A2 | rs1927355 | 13 | 111067993 | t | c | 0.4326 | 0.0433 | 0.016 | 0.0062 | ++-+?+++?+? | 0.05703 | 0.0365 | 0.0291 | 1.2545 | 0.2102 |
| COL4A2 | rs35010366 | 13 | 111120030 | t | c | 0.1615 | 0.0581 | 0.022 | 0.0075 | ++++?-+??+? | 0.7174 | 0.0608 | 0.0377 | 1.6140 | 0.1070 |
| COL4A2 | rs750598 | 13 | 111028978 | a | g | 0.3461 | 0.0448 | 0.016 | 0.0063 | ++--?++??+? | 0.09382 | 0.0345 | 0.0300 | 1.1524 | 0.2496 |
| COL4A2 | rs10161783 | 13 | 111009055 | c | t | 0.1671 | 0.1597 | 0.058 | 0.0062 | -?++?????+? | 0.4313 | 0.0327 | 0.0391 | 0.8376 | 0.4026 |
| COL4A2 | rs10220229 | 13 | 111005933 | c | g | 0.1475 | 0.0649 | 0.024 | 0.0074 | ++++?????+? | 0.1699 | 0.0375 | 0.0406 | 0.9247 | 0.3555 |
| COL4A2 | rs113551653 | 13 | 111037604 | a | g | 0.0556 | 0.241 | 0.09 | 0.0075 | ??+-??+??+? | 0.2687 | 0.0492 | 0.1126 | 0.4371 | 0.6622 |
| COL4A2 | rs7323228 | 13 | 111064417 | c | t | 0.3507 | 0.0437 | 0.016 | 0.0075 | ++--?++??+? | 0.1062 | 0.0238 | 0.0296 | 0.8022 | 0.4227 |
| COL4A2 | rs9521730 | 13 | 111031180 | a | g | 0.3445 | 0.0436 | 0.016 | 0.0079 | ++--?++??+? | 0.1024 | 0.0329 | 0.0302 | 1.0906 | 0.2759 |
| COL4A2 | rs9588151 | 13 | 111039357 | t | c | 0.3305 | 0.0441 | 0.017 | 0.0085 | ++-+?++??+? | 0.3071 | 0.0325 | 0.0306 | 1.0640 | 0.2878 |
| COL4A2 | rs7358800 | 13 | 111012857 | g | a | 0.1525 | 0.0623 | 0.024 | 0.0089 | -+++?+???+? | 0.325 | 0.0328 | 0.0392 | 0.8360 | 0.4035 |
| COL4A2 | rs4773173 | 13 | 111025118 | g | a | 0.3445 | 0.0428 | 0.016 | 0.0090 | ++--?++??+? | 0.1043 | 0.0340 | 0.0300 | 1.1343 | 0.2571 |
| COL4A2 | rs11619651 | 13 | 110985998 | t | c | 0.086 | 0.0766 | 0.03 | 0.0098 | ++-+?++??+? | 0.7476 | 0.0027 | 0.0551 | 0.0487 | 0.9612 |
| COL4A2 | rs9559776 | 13 | 111005332 | g | a | 0.1928 | 0.0547 | 0.022 | 0.0115 | -+++?????+? | 0.2099 | 0.0141 | 0.0374 | 0.3773 | 0.7061 |
| COL4A2 | rs11619656 | 13 | 110986042 | t | c | 0.0861 | 0.0759 | 0.03 | 0.0104 | ++-+?++??+? | 0.7405 | 0.0027 | 0.0551 | 0.0487 | 0.9612 |
| COL4A2 | rs7330054 | 13 | 110986632 | a | g | 0.0862 | 0.076 | 0.03 | 0.0104 | ++-+?++??+? | 0.7044 | 0.0030 | 0.0551 | 0.0546 | 0.9565 |
| COL4A2 | rs79603296 | 13 | 111120007 | a | g | 0.1817 | -0.0523 | 0.021 | 0.0121 | ----?++??-? | 0.2273 | -0.0827 | 0.0336 | -2.4660 | 0.0139 |
| COL4A2 | rs74127425 | 13 | 111033091 | t | c | 0.0721 | 0.1982 | 0.08 | 0.0132 | ??+-??+??+? | 0.401 | 0.0483 | 0.1127 | 0.4285 | 0.6685 |
| COL4A2 | rs4486743 | 13 | 111074859 | a | g | 0.1066 | 0.1665 | 0.07 | 0.0176 | +?++?+???+? | 0.6704 | 0.0478 | 0.0480 | 0.9958 | 0.3197 |
| COL4A2 | rs7330111 | 13 | 110986721 | a | g | 0.0856 | 0.0734 | 0.03 | 0.0136 | ++-+?++??+? | 0.7547 | 0.0030 | 0.0551 | 0.0546 | 0.9565 |
| COL4A2 | rs9515200 | 13 | 111036022 | c | g | 0.369 | 0.0397 | 0.016 | 0.0143 | ++--?++??+? | 0.0724 | 0.0315 | 0.0297 | 1.0593 | 0.2899 |
| COL4A2 | rs11617664 | 13 | 110986403 | g | a | 0.0866 | 0.0725 | 0.03 | 0.0143 | ++-+?++??+? | 0.7027 | 0.0027 | 0.0551 | 0.0487 | 0.9612 |

| | | | | | | | | | | | | | | | |
|---|---|---|---|---|---|---|---|---|---|---|---|---|---|---|---|
| COL4A2 | rs9521739 | 13 | 111038803 | g | a | 0.3694 | 0.0392 | 0.016 | 0.0157 | ++--?++??+? | 0.03188 | 0.0296 | 0.0299 | 0.9888 | 0.3232 |
| COL4A2 | rs61963219 | 13 | 111066210 | c | t | 0.1045 | 0.0615 | 0.026 | 0.0170 | -+++?++??+? | 0.1631 | 0.0524 | 0.0460 | 1.1403 | 0.2546 |
| COL4A2 | rs56346803 | 13 | 111011400 | t | a | 0.1749 | 0.0513 | 0.022 | 0.0170 | -+-+??-??+? | 0.0332 | 0.0350 | 0.0428 | 0.8172 | 0.4142 |
| COL4A2 | rs72655755 | 13 | 110987347 | g | a | 0.0718 | 0.0742 | 0.032 | 0.0189 | -++???++?-? | 0.3803 | 0.0032 | 0.0556 | 0.0571 | 0.9545 |
| COL4A2 | rs8000189 | 13 | 111075881 | c | t | 0.387 | 0.0384 | 0.016 | 0.0167 | ++-+?++??+? | 0.1808 | 0.0331 | 0.0309 | 1.0716 | 0.2844 |
| COL4A2 | rs9301447 | 13 | 111004118 | g | a | 0.2314 | 0.0462 | 0.02 | 0.0195 | -+++??+-?+? | 0.4455 | 0.0158 | 0.0373 | 0.4240 | 0.6717 |
| COL4A2 | rs9521732 | 13 | 111033821 | a | c | 0.4351 | 0.0347 | 0.015 | 0.0188 | ++-+?+++++? | 0.2959 | 0.0456 | 0.0287 | 1.5917 | 0.1120 |
| COL4A2 | rs952359 | 13 | 111026734 | a | g | 0.357 | 0.0381 | 0.016 | 0.0194 | ++--?++??+? | 0.1468 | 0.0348 | 0.0300 | 1.1577 | 0.2475 |
| COL4A2 | rs4771671 | 13 | 111008280 | g | a | 0.1497 | 0.0577 | 0.025 | 0.0200 | -++??????+? | 0.4792 | 0.0311 | 0.0396 | 0.7856 | 0.4324 |
| COL4A2 | rs7328815 | 13 | 111027169 | c | a | 0.072 | 0.092 | 0.041 | 0.0257 | +++-+++?+++ | 0.6327 | 0.0483 | 0.1127 | 0.4285 | 0.6685 |
| COL4A2 | rs9555690 | 13 | 111013190 | c | t | 0.1262 | 0.0556 | 0.024 | 0.0212 | -+++?+++?+? | 0.4754 | 0.0374 | 0.0400 | 0.9342 | 0.3506 |
| COL4A2 | rs9559788 | 13 | 111048635 | t | c | 0.3118 | 0.0393 | 0.017 | 0.0196 | -+-+?-+??+? | 0.2417 | 0.0161 | 0.0305 | 0.5279 | 0.5978 |
| COL4A2 | rs4771678 | 13 | 111076940 | t | c | 0.2987 | 0.0397 | 0.017 | 0.0200 | ++-+?++??+? | 0.3349 | 0.0318 | 0.0323 | 0.9841 | 0.3255 |
| COL4A2 | rs9559791 | 13 | 111057215 | g | a | 0.0808 | 0.0673 | 0.03 | 0.0224 | -+++?++??+? | 0.1625 | 0.0885 | 0.0473 | 1.8696 | 0.0620 |
| COL4A2 | rs9301448 | 13 | 111006080 | g | c | 0.1993 | 0.0488 | 0.021 | 0.0226 | -+++?????+? | 0.3418 | 0.0112 | 0.0371 | 0.3026 | 0.7623 |
| COL4A2 | rs61963204 | 13 | 111055856 | a | g | 0.0808 | 0.0667 | 0.03 | 0.0236 | -+++?++??+? | 0.1557 | 0.0885 | 0.0473 | 1.8696 | 0.0620 |
| COL4A2 | rs8001365 | 13 | 111075787 | t | c | 0.3785 | 0.037 | 0.016 | 0.0214 | ++-+?++??+? | 0.2129 | 0.0329 | 0.0309 | 1.0636 | 0.2880 |
| COL4A2 | rs4771680 | 13 | 111098017 | c | t | 0.1639 | -0.0488 | 0.022 | 0.0236 | -+--?-+??+? | 0.3828 | -0.0732 | 0.0355 | -2.0606 | 0.0398 |
| COL4A2 | rs4773180 | 13 | 111062015 | t | g | 0.1025 | 0.0867 | 0.039 | 0.0268 | -?++?-+?++? | 0.1447 | 0.0553 | 0.0467 | 1.1857 | 0.2362 |
| COL4A2 | rs10161785 | 13 | 111008969 | g | a | 0.1483 | 0.0557 | 0.025 | 0.0252 | -++??????+? | 0.4172 | 0.0327 | 0.0391 | 0.8376 | 0.4026 |
| COL4A2 | rs9555696 | 13 | 111050335 | a | g | 0.0809 | 0.0647 | 0.03 | 0.0283 | -+++?++??+? | 0.1527 | 0.0885 | 0.0473 | 1.8696 | 0.0620 |
| COL4A2 | rs9559789 | 13 | 111052461 | c | g | 0.0807 | 0.0646 | 0.03 | 0.0285 | -+++?++??+? | 0.1548 | 0.0885 | 0.0473 | 1.8696 | 0.0620 |
| COL4A2 | rs9521713 | 13 | 111009357 | c | t | 0.1483 | 0.0545 | 0.025 | 0.0285 | -++??????+? | 0.441 | 0.0327 | 0.0391 | 0.8376 | 0.4026 |
| COL4A2 | rs9301450 | 13 | 111009173 | g | a | 0.1481 | 0.0544 | 0.025 | 0.0287 | -++??????+? | 0.4414 | 0.0327 | 0.0391 | 0.8376 | 0.4026 |
| COL4A2 | rs9559792 | 13 | 111059093 | t | c | 0.0805 | 0.0642 | 0.03 | 0.0298 | -+++?++??+? | 0.1576 | 0.0885 | 0.0473 | 1.8696 | 0.0620 |
| COL4A2 | rs72655784 | 13 | 111037130 | a | g | 0.068 | -0.0716 | 0.033 | 0.0276 | +-+-??-??-? | 0.0757 | -0.0117 | 0.0743 | -0.1569 | 0.8754 |
| COL4A2 | rs7993125 | 13 | 110986466 | a | g | 0.0723 | 0.0718 | 0.033 | 0.0290 | ++-+?+???+? | 0.5986 | 0.0032 | 0.0551 | 0.0587 | 0.9532 |
| COL4A2 | rs445348 | 13 | 111158874 | a | g | 0.1912 | 0.1052 | 0.049 | 0.0312 | ??++??+??+? | 0.05865 | 0.1470 | 0.0527 | 2.7925 | 0.0054 |
| COL4A2 | rs9555715 | 13 | 111153479 | c | t | 0.1016 | 0.0566 | 0.027 | 0.0343 | ++++?-+??+? | 0.1823 | 0.1197 | 0.0499 | 2.3967 | 0.0168 |
| COL4A2 | rs12873729 | 13 | 111142468 | a | g | 0.0772 | -0.0661 | 0.031 | 0.0330 | --+-?--??-? | 0.1916 | -0.0058 | 0.0662 | -0.0875 | 0.9303 |
| COL4A2 | rs12866980 | 13 | 111139386 | g | c | 0.0917 | 0.064 | 0.03 | 0.0332 | ++-+?-+??+? | 0.2551 | 0.0045 | 0.0668 | 0.0676 | 0.9462 |
| COL4A2 | rs9521740 | 13 | 111051559 | a | g | 0.3668 | 0.0349 | 0.016 | 0.0331 | ++--?+-??+? | 0.07186 | 0.0130 | 0.0301 | 0.4328 | 0.6653 |
| COL4A2 | rs6492275 | 13 | 111097453 | t | c | 0.1601 | -0.0461 | 0.022 | 0.0342 | -+--?-+??+? | 0.2035 | -0.0752 | 0.0355 | -2.1145 | 0.0349 |
| COL4A2 | rs9559775 | 13 | 111002576 | a | g | 0.0681 | 0.0674 | 0.033 | 0.0390 | -+++??-??+? | 0.1271 | 0.0698 | 0.0538 | 1.2960 | 0.1955 |

| | | | | | | | | | | | | | | | |
|---|---|---|---|---|---|---|---|---|---|---|---|---|---|---|---|
| COL4A2 | rs9559833 | 13 | 111162252 | a | g | 0.0969 | 0.0591 | 0.029 | 0.0376 | ?+++??+??+? | 0.02863 | 0.1090 | 0.0523 | 2.0839 | 0.0376 |
| COL4A2 | rs7982993 | 13 | 111051960 | c | a | 0.404 | 0.0316 | 0.015 | 0.0351 | ++--?+-+++? | 0.1698 | 0.0123 | 0.0301 | 0.4084 | 0.6831 |
| COL4A2 | rs61963249 | 13 | 111105637 | g | t | 0.2845 | -0.0343 | 0.016 | 0.0342 | --+-?+-?--? | 0.00989 | -0.0283 | 0.0320 | -0.8849 | 0.3766 |
| COL4A2 | rs146346363 | 13 | 111120477 | c | a | 0.0238 | 0.1123 | 0.054 | 0.0390 | ++-+??+??+? | 0.5736 | 0.0597 | 0.0847 | 0.7048 | 0.4812 |
| COL4A2 | rs1999013 | 13 | 111039949 | g | a | 0.3975 | 0.0357 | 0.017 | 0.0362 | ++-+?-???+? | 0.08911 | 0.0363 | 0.0292 | 1.2423 | 0.2146 |
| COL4A2 | rs9521735 | 13 | 111037328 | c | g | 0.4072 | 0.0321 | 0.016 | 0.0443 | ++-++++??+? | 0.1171 | 0.0370 | 0.0293 | 1.2635 | 0.2069 |
| COL4A2 | rs4771672 | 13 | 111008301 | t | c | 0.1502 | 0.0509 | 0.025 | 0.0411 | -++????-?+? | 0.5128 | 0.0314 | 0.0396 | 0.7931 | 0.4280 |
| COL4A2 | rs9559790 | 13 | 111052898 | c | t | 0.0912 | 0.0563 | 0.028 | 0.0428 | -+++?+-??+? | 0.1044 | 0.0885 | 0.0473 | 1.8696 | 0.0620 |
| COL4A2 | rs1927346 | 13 | 111052659 | a | g | 0.3663 | 0.0334 | 0.016 | 0.0410 | ++--?+-??+? | 0.06829 | 0.0142 | 0.0300 | 0.4731 | 0.6363 |
| COL4A2 | rs9521734 | 13 | 111037289 | t | a | 0.3959 | 0.0328 | 0.016 | 0.0414 | ++--?++??+? | 0.05523 | 0.0328 | 0.0294 | 1.1189 | 0.2637 |
| COL4A2 | rs4586292 | 13 | 111049776 | t | c | 0.3545 | 0.0332 | 0.016 | 0.0422 | ++--?+-??+? | 0.1278 | 0.0122 | 0.0304 | 0.4005 | 0.6889 |
| COL4A2 | rs1927347 | 13 | 111052511 | t | c | 0.3663 | 0.0331 | 0.016 | 0.0427 | ++--?+-??+? | 0.06917 | 0.0142 | 0.0300 | 0.4731 | 0.6363 |
| COL4A2 | rs12867262 | 13 | 111014433 | g | a | 0.3464 | 0.0358 | 0.018 | 0.0453 | ++-+?????+? | 0.08503 | 0.0463 | 0.0305 | 1.5190 | 0.1293 |
| COL4A2 | rs4773188 | 13 | 111117410 | t | c | 0.2212 | -0.0388 | 0.019 | 0.0407 | ----?++??-? | 0.06271 | -0.0895 | 0.0317 | -2.8223 | 0.0049 |
| COL4A2 | rs9515201 | 13 | 111040798 | a | c | 0.4213 | 0.05 | 0.025 | 0.0471 | -?-+?++?++? | 0.00707 | 0.0192 | 0.0310 | 0.6203 | 0.5353 |
| COL4A2 | rs34011931 | 13 | 111077516 | g | a | 0.3426 | 0.0333 | 0.016 | 0.0422 | ++-+?++??+? | 0.384 | 0.0320 | 0.0322 | 0.9929 | 0.3212 |
| COL4A2 | rs12585289 | 13 | 111067420 | g | a | 0.0893 | 0.0556 | 0.028 | 0.0483 | -+++?+++?+? | 0.1377 | 0.0610 | 0.0473 | 1.2895 | 0.1977 |
| COL4A2 | rs4555010 | 13 | 111049838 | c | t | 0.0818 | 0.0573 | 0.029 | 0.0490 | -+++?-+??+? | 0.1711 | 0.0885 | 0.0473 | 1.8696 | 0.0620 |
| COL4A2 | rs1927344 | 13 | 111053219 | g | a | 0.3663 | 0.0327 | 0.016 | 0.0458 | ++--?+-??+? | 0.07702 | 0.0142 | 0.0300 | 0.4731 | 0.6363 |
| COL4A2 | rs7988399 | 13 | 111122893 | t | c | 0.1056 | -0.1911 | 0.091 | 0.0353 | -?+?+-???-+ | 0.00339 | -0.1089 | 0.0878 | -1.2398 | 0.2155 |
| COL4A2 | rs7993934 | 13 | 111074915 | c | t | 0.387 | 0.0333 | 0.017 | 0.0492 | ++-+?+???+? | 0.2486 | 0.0346 | 0.0308 | 1.1231 | 0.2619 |
| COL4A2 | rs9515199 | 13 | 111033704 | c | t | 0.4147 | 0.0313 | 0.016 | 0.0499 | ++-+?++??+? | 0.1513 | 0.0456 | 0.0287 | 1.5917 | 0.1120 |
| COL4A2 | rs7320419 | 13 | 111126023 | g | a | 0.1893 | 0.1065 | 0.052 | 0.0418 | -?++?+???+? | 0.4105 | 0.0886 | 0.0392 | 2.2606 | 0.0242 |
| CALD1 | rs10279106 | 7 | 134580986 | g | t | 0.4128 | 0.0492 | 0.015 | **0.0013** | -++-?++?++? | 0.611 | 0.0391 | 0.0201 | 1.9411 | 0.0527 |
| CALD1 | rs75807182 | 7 | 134561172 | g | a | 0.0666 | -0.0942 | 0.033 | 0.0040 | -+--??+??-? | 0.5365 | -0.0576 | 0.0379 | -1.5213 | 0.1287 |
| CALD1 | rs6956185 | 7 | 134509941 | a | g | 0.1073 | -0.0693 | 0.026 | 0.0066 | --+-?--??+? | 0.8345 | -0.0047 | 0.0307 | -0.1540 | 0.8777 |
| CALD1 | rs73151918 | 7 | 134539940 | a | g | 0.109 | -0.0673 | 0.025 | 0.0078 | --+-?+-??+? | 0.2406 | -0.0406 | 0.0315 | -1.2878 | 0.1983 |
| CALD1 | rs73151921 | 7 | 134539941 | t | c | 0.109 | -0.0673 | 0.025 | 0.0078 | --+-?+-??+? | 0.2406 | -0.0406 | 0.0315 | -1.2878 | 0.1983 |
| CALD1 | rs10225390 | 7 | 134629959 | g | a | 0.2336 | -0.0501 | 0.019 | 0.0086 | +--+??-??-? | 0.3567 | -0.0119 | 0.0265 | -0.4510 | 0.6522 |
| CALD1 | rs3800727 | 7 | 134531844 | a | g | 0.1258 | -0.0593 | 0.024 | 0.0130 | --+-?+-??+? | 0.365 | -0.0195 | 0.0295 | -0.6626 | 0.5079 |
| CALD1 | rs76347330 | 7 | 134599480 | c | t | 0.0608 | -0.0856 | 0.034 | 0.0122 | +-+-??-??-? | 0.5141 | -0.0719 | 0.0383 | -1.8768 | 0.0610 |
| CALD1 | rs16874576 | 7 | 134521785 | g | t | 0.0643 | -0.0786 | 0.031 | 0.0123 | -+-+??-?--? | 0.1352 | -0.0514 | 0.0377 | -1.3630 | 0.1734 |
| CALD1 | rs4576376 | 7 | 134580869 | t | c | 0.3669 | 0.0402 | 0.017 | 0.0151 | -++-?++??+? | 0.67 | 0.0391 | 0.0201 | 1.9411 | 0.0527 |
| CALD1 | rs17206517 | 7 | 134511033 | c | g | 0.132 | -0.0551 | 0.023 | 0.0180 | --+-?+-??-? | 0.9847 | -0.0137 | 0.0282 | -0.4862 | 0.6270 |

| | | | | | | | | | | | | | | | |
|---|---|---|---|---|---|---|---|---|---|---|---|---|---|---|---|
| CALD1 | rs10249517 | 7 | 134641293 | a | g | 0.4288 | -0.0427 | 0.018 | 0.0170 | ?-?+?????-? | 0.3394 | -0.0389 | 0.0227 | -1.7103 | 0.0878 |
| CALD1 | rs3800717 | 7 | 134510505 | t | c | 0.1323 | -0.0535 | 0.023 | 0.0203 | --+-?+--?-? | 0.8843 | -0.0147 | 0.0281 | -0.5240 | 0.6005 |
| CALD1 | rs6467561 | 7 | 134505711 | a | g | 0.4555 | 0.0935 | 0.041 | 0.0236 | +?-+?+???+? | 0.1658 | 0.0357 | 0.0203 | 1.7545 | 0.0799 |
| CALD1 | rs3800718 | 7 | 134518136 | c | t | 0.1086 | -0.0567 | 0.026 | 0.0281 | --+-?+-??-? | 0.7084 | -0.0186 | 0.0306 | -0.6067 | 0.5443 |
| CALD1 | rs3800725 | 7 | 134531742 | g | a | 0.131 | -0.0516 | 0.024 | 0.0288 | --+-?+-??+? | 0.5082 | -0.0129 | 0.0298 | -0.4330 | 0.6652 |
| CALD1 | rs3778851 | 7 | 134531076 | a | g | 0.1311 | -0.0511 | 0.024 | 0.0304 | --+-?+-??+? | 0.5577 | -0.0129 | 0.0298 | -0.4330 | 0.6652 |
| CALD1 | rs7807100 | 7 | 134524424 | t | c | 0.1304 | -0.0509 | 0.024 | 0.0315 | --+-?+-??+? | 0.566 | -0.0129 | 0.0298 | -0.4330 | 0.6652 |
| CALD1 | rs56123463 | 7 | 134524700 | c | t | 0.1304 | -0.0508 | 0.024 | 0.0319 | --+-?+-??+? | 0.5755 | -0.0129 | 0.0298 | -0.4330 | 0.6652 |
| CALD1 | rs7794696 | 7 | 134504019 | t | c | 0.4112 | -0.0347 | 0.016 | 0.0309 | --+-?--??+? | 0.4149 | -0.0635 | 0.0203 | -3.1291 | 0.0018 |
| CALD1 | rs12666326 | 7 | 134522786 | t | c | 0.1303 | -0.0498 | 0.024 | 0.0357 | --+-?+-??+? | 0.5404 | -0.0112 | 0.0301 | -0.3720 | 0.7100 |
| CALD1 | rs4728338 | 7 | 134532354 | g | a | 0.0898 | -0.0606 | 0.028 | 0.0312 | --++?--??-? | 0.8534 | -0.0070 | 0.0396 | -0.1762 | 0.8602 |
| CALD1 | rs7798969 | 7 | 134547679 | g | t | 0.3527 | 0.0355 | 0.017 | 0.0315 | ++-+?++?+-? | 0.4698 | 0.0348 | 0.0218 | 1.5932 | 0.1116 |
| CALD1 | rs7777356 | 7 | 134519965 | a | g | 0.0903 | -0.0601 | 0.028 | 0.0325 | ---+?--??-? | 0.9116 | -0.0011 | 0.0402 | -0.0277 | 0.9779 |
| CALD1 | rs4728341 | 7 | 134605106 | c | t | 0.4575 | -0.0334 | 0.016 | 0.0367 | --++?--+?-? | 0.752 | -0.0064 | 0.0212 | -0.3030 | 0.7620 |
| CALD1 | rs6954250 | 7 | 134640036 | c | g | 0.4321 | -0.0362 | 0.017 | 0.0378 | ?+--???-?+? | 0.05266 | -0.0368 | 0.0227 | -1.6212 | 0.1056 |
| CALD1 | rs11974957 | 7 | 134609545 | g | a | 0.4606 | -0.0327 | 0.016 | 0.0406 | --++?--??-? | 0.5867 | -0.0071 | 0.0199 | -0.3583 | 0.7202 |
| CALD1 | rs10241656 | 7 | 134602289 | a | c | 0.474 | -0.0301 | 0.015 | 0.0425 | --++?--?--? | 0.8826 | -0.0065 | 0.0200 | -0.3264 | 0.7443 |
| CALD1 | rs741688 | 7 | 134540106 | c | t | 0.1277 | -0.0538 | 0.026 | 0.0387 | ++-+?-???-? | 0.2322 | -0.0295 | 0.0313 | -0.9431 | 0.3460 |
| CALD1 | rs1869261 | 7 | 134503247 | c | t | 0.3873 | 0.0829 | 0.041 | 0.0414 | +?++?+???-? | 0.2444 | 0.0397 | 0.0204 | 1.9483 | 0.0518 |
| CALD1 | rs10488460 | 7 | 134506790 | t | c | 0.3991 | 0.0323 | 0.016 | 0.0436 | ++++?+-??+? | 0.1022 | 0.0331 | 0.0204 | 1.6212 | 0.1055 |
| CALD1 | rs3800714 | 7 | 134500954 | t | c | 0.3866 | 0.0324 | 0.016 | 0.0436 | ++++?++??++ | 0.1056 | 0.0397 | 0.0204 | 1.9483 | 0.0518 |
| CALD1 | rs993034 | 7 | 134546809 | t | a | 0.3662 | 0.0336 | 0.017 | 0.0414 | ++-+?++??-? | 0.5512 | 0.0242 | 0.0208 | 1.1649 | 0.2445 |
| CALD1 | rs7809465 | 7 | 134506861 | a | g | 0.3991 | 0.032 | 0.016 | 0.0455 | ++++?+-??-? | 0.09426 | 0.0332 | 0.0204 | 1.6258 | 0.1045 |
| CALD1 | rs6955684 | 7 | 134573358 | a | g | 0.2158 | 0.0379 | 0.019 | 0.0496 | -++-?-+??+? | 0.3076 | 0.0242 | 0.0255 | 0.9497 | 0.3426 |
| CALD1 | rs2006241 | 7 | 134539706 | t | g | 0.1272 | -0.0531 | 0.026 | 0.0413 | --+-?+???+? | 0.2458 | -0.0322 | 0.0313 | -1.0316 | 0.3027 |
| CALD1 | rs4732061 | 7 | 134532611 | t | c | 0.0901 | -0.057 | 0.028 | 0.0427 | --++?--??-? | 0.8543 | -0.0070 | 0.0396 | -0.1762 | 0.8602 |
| CALD1 | rs741689 | 7 | 134539857 | a | g | 0.1272 | -0.0531 | 0.026 | 0.0415 | --+-?+???+? | 0.2486 | -0.0322 | 0.0313 | -1.0316 | 0.3027 |
| CALD1 | rs4732062 | 7 | 134547955 | g | a | 0.366 | 0.0334 | 0.017 | 0.0426 | ++-+?++??-? | 0.5581 | 0.0241 | 0.0208 | 1.1605 | 0.2463 |
| CALD1 | rs4554410 | 7 | 134538392 | g | a | 0.0754 | -0.0648 | 0.032 | 0.0408 | ----?--??+? | 0.9836 | -0.0004 | 0.0421 | -0.0091 | 0.9927 |
| CALD1 | rs12673459 | 7 | 134506623 | t | c | 0.3991 | 0.0318 | 0.016 | 0.0468 | ++++?+-??-? | 0.1042 | 0.0331 | 0.0204 | 1.6212 | 0.1055 |
| CALD1 | rs10232569 | 7 | 134549053 | g | a | 0.3663 | 0.0334 | 0.017 | 0.0433 | ++-+?++??-? | 0.5505 | 0.0258 | 0.0208 | 1.2419 | 0.2147 |
| CALD1 | rs10251114 | 7 | 134541563 | t | a | 0.1274 | -0.0527 | 0.026 | 0.0426 | ++-+?-???-? | 0.2449 | -0.0295 | 0.0313 | -0.9431 | 0.3460 |
| CALD1 | rs3735043 | 7 | 134613311 | c | t | 0.4564 | -0.0313 | 0.016 | 0.0480 | --++?--??-- | 0.7953 | -0.0040 | 0.0199 | -0.1999 | 0.8416 |
| CALD1 | rs2347901 | 7 | 134601468 | t | c | 0.4681 | -0.0314 | 0.016 | 0.0496 | --++?--??-? | 0.7875 | -0.0065 | 0.0200 | -0.3264 | 0.7443 |

| | | | | | | | | | | | | | | | |
|---|---|---|---|---|---|---|---|---|---|---|---|---|---|---|---|
| CALD1 | rs741691 | 7 | 134539294 | a | g | 0.1271 | -0.052 | 0.026 | 0.0460 | --+-?+???+? | 0.2316 | -0.0246 | 0.0313 | -0.7857 | 0.4324 |
| CALD1 | rs3800741 | 7 | 134541066 | a | t | 0.1274 | -0.0518 | 0.026 | 0.0464 | --+-?+???+? | 0.2483 | -0.0295 | 0.0313 | -0.9431 | 0.3460 |
| CALD1 | rs10247845 | 7 | 134548859 | t | c | 0.3652 | 0.0327 | 0.017 | 0.0480 | ++-+?++??-? | 0.5225 | 0.0258 | 0.0208 | 1.2419 | 0.2147 |
| CALD1 | rs3823568 | 7 | 134538207 | t | c | 0.1271 | -0.0515 | 0.026 | 0.0478 | --+-?+???+? | 0.2091 | -0.0246 | 0.0313 | -0.7857 | 0.4324 |
| CALD1 | rs3800738 | 7 | 134538132 | c | t | 0.1271 | -0.0515 | 0.026 | 0.0481 | ++-+?-???-? | 0.209 | -0.0246 | 0.0313 | -0.7857 | 0.4324 |
| CALD1 | rs10243665 | 7 | 134547878 | g | t | 0.1516 | -0.0472 | 0.024 | 0.0490 | -+-+?-???-? | 0.2601 | -0.0354 | 0.0288 | -1.2299 | 0.2192 |
| CALD1 | rs10232322 | 7 | 134548868 | a | g | 0.1515 | -0.047 | 0.024 | 0.0495 | -+-+?-???-? | 0.2847 | -0.0359 | 0.0285 | -1.2575 | 0.2090 |

**Supplementary Table 6. Associations of candidate gene expression and protein abundance with pathological AD by brain region in ROSMAP and MSBB.**

| | | | Transcriptomics | | | | | Proteomics | | | |
|---|---|---|---|---|---|---|---|---|---|---|---|
| **Gene** | **Cohort** | **Brain region** | **OR** | **CI_L** | **CI_U** | **p** | **p_FDR** | **OR** | **CI_L** | **CI_U** | **p** |
| CALM3 | ROSMAP | Dorsolateral prefrontal cortex (DLPFC) | 0.813 | 0.588 | 1.123 | 0.208 | 0.312 | | | | |
| | ROSMAP | Posterior cingulate cortex (PCC) | 0.838 | 0.475 | 1.478 | 0.542 | 0.542 | | | | |
| | ROSMAP | Anterior caudate (AC) | 0.516 | 0.319 | 0.836 | 0.007 | 0.021 | | | | |
| | MSBB | Frontal pole (BM10) | 1.120 | 0.283 | 4.430 | 0.873 | 0.873 | | | | |
| | MSBB | Superior temporal gyrus (BM22) | 0.438 | 0.114 | 1.684 | 0.230 | 0.308 | | | | |
| | MSBB | Parahippocampal gyrus (BM36) | 0.200 | 0.046 | 0.875 | 0.033 | 0.132 | | | | |
| | MSBB | Inferior frontal gyrus (BM44) | 0.384 | 0.085 | 1.728 | 0.213 | 0.308 | | | | |
| POMP | ROSMAP | Dorsolateral prefrontal cortex (DLPFC) | 0.506 | 0.309 | 0.828 | 0.007 | 0.011 | 1.001 | 0.978 | 1.025 | 0.958 |
| | ROSMAP | Posterior cingulate cortex (PCC) | 0.218 | 0.090 | 0.531 | 0.001 | 0.003 | | | | |
| | ROSMAP | Anterior caudate (AC) | 0.251 | 0.080 | 0.785 | 0.017 | 0.017 | | | | |
| | MSBB | Frontal pole (BM10) | 0.010 | 0.001 | 0.148 | 0.001 | 0.004 | | | | |
| | MSBB | Superior temporal gyrus (BM22) | 0.320 | 0.028 | 3.635 | 0.359 | 0.479 | | | | |
| | MSBB | Parahippocampal gyrus (BM36) | 0.066 | 0.003 | 1.378 | 0.080 | 0.160 | | | | |
| | MSBB | Inferior frontal gyrus (BM44) | 1.148 | 0.067 | 19.648 | 0.924 | 0.924 | | | | |
| COL4A2 | ROSMAP | Dorsolateral prefrontal cortex (DLPFC) | 0.838 | 0.658 | 1.067 | 0.155 | 0.155 | 1.010 | 0.975 | 1.046 | 0.568 |
| | ROSMAP | Posterior cingulate cortex (PCC) | 0.593 | 0.424 | 0.830 | 0.002 | 0.003 | | | | |
| | ROSMAP | Anterior caudate (AC) | 0.627 | 0.473 | 0.830 | 0.001 | 0.003 | | | | |
| | MSBB | Frontal pole (BM10) | 1.039 | 0.370 | 2.915 | 0.943 | 0.943 | | | | |
| | MSBB | Superior temporal gyrus (BM22) | 1.156 | 0.501 | 2.666 | 0.733 | 0.943 | | | | |
| | MSBB | Parahippocampal gyrus (BM36) | 1.411 | 0.584 | 3.407 | 0.445 | 0.890 | | | | |
| | MSBB | Inferior frontal gyrus (BM44) | 0.689 | 0.260 | 1.829 | 0.456 | 0.890 | | | | |
| CALD1 | ROSMAP | Dorsolateral prefrontal cortex (DLPFC) | 1.430 | 1.002 | 2.042 | 0.049 | 0.147 | 0.965 | 0.935 | 0.995 | 0.020 |
| | ROSMAP | Posterior cingulate cortex (PCC) | 1.501 | 0.857 | 2.628 | 0.156 | 0.234 | | | | |
| | ROSMAP | Anterior caudate (AC) | 1.402 | 0.763 | 2.576 | 0.275 | 0.275 | | | | |
| | MSBB | Frontal pole (BM10) | 0.877 | 0.265 | 2.906 | 0.830 | 0.830 | | | | |
| | MSBB | Superior temporal gyrus (BM22) | 2.214 | 0.742 | 6.608 | 0.154 | 0.308 | | | | |
| | MSBB | Parahippocampal gyrus (BM36) | 2.054 | 0.564 | 7.483 | 0.275 | 0.367 | | | | |
| | MSBB | Inferior frontal gyrus (BM44) | 3.762 | 0.832 | 17.017 | 0.085 | 0.308 | | | | |

**Supplementary Table 7. Associations between cell type-specific candidate gene expression and pathological AD in the ROSMAP dorsolateral prefrontal cortex.**

| gene | celltype | cluster | OR | CI_L | CI_U | p | p_fdr |
|---|---|---|---|---|---|---|---|
| CALM3 | astrocytes | Ast.1 | 0.9578 | 0.9429 | 0.9730 | 7.75E-08 | 1.36E-07 |
| CALM3 | astrocytes | Ast.3 | 0.9721 | 0.9596 | 0.9848 | 1.91E-05 | 2.67E-05 |
| CALM3 | astrocytes | Ast.4 | 1.0210 | 1.0016 | 1.0407 | 0.033619 | 0.033619 |
| CALM3 | astrocytes | Ast.5 | 1.0908 | 1.0611 | 1.1214 | 7.08E-10 | 2.48E-09 |
| CALM3 | astrocytes | Ast.6 | 0.8478 | 0.7995 | 0.8991 | 3.59E-08 | 8.38E-08 |
| CALM3 | astrocytes | Ast.7 | 0.6784 | 0.6061 | 0.7593 | 1.52E-11 | 1.06E-10 |
| CALM3 | astrocytes | Ast.8 | 1.1660 | 1.0464 | 1.2993 | 0.005417 | 0.00632 |
| CALM3 | oligodendrocytes | Oli.10 | 0.9698 | 0.9533 | 0.9866 | 0.000467 | 0.000701 |
| CALM3 | oligodendrocytes | Oli.11 | 0.9552 | 0.9407 | 0.9700 | 4.92E-09 | 1.48E-08 |
| CALM3 | oligodendrocytes | Oli.13 | 0.9521 | 0.9201 | 0.9852 | 0.004899 | 0.004899 |
| COL4A2 | astrocytes | Ast.7 | 0.8849 | 0.8120 | 0.9644 | 0.005337 | 0.005337 |
| COL4A2 | endothelial | End.4 | 0.8979 | 0.8175 | 0.9861 | 0.024316 | 0.034576 |
| COL4A2 | endothelial | Erythrocytes | 0.6914 | 0.5346 | 0.8940 | 0.004894 | 0.029364 |
| COL4A2 | endothelial | Fib.1 | 4.2067 | 1.2885 | 13.7342 | 0.017318 | 0.034576 |
| COL4A2 | endothelial | Neutrophils | 1.7980 | 1.0685 | 3.0254 | 0.027129 | 0.034576 |
| COL4A2 | endothelial | Peri.1 | 0.9536 | 0.9125 | 0.9966 | 0.034576 | 0.034576 |
| COL4A2 | endothelial | SMC.1 | 1.0696 | 1.0056 | 1.1376 | 0.032467 | 0.034576 |
| CALD1 | astrocytes | Ast.1 | 0.9852 | 0.9709 | 0.9998 | 0.046311 | 0.231555 |
| CALD1 | astrocytes | Ast.2 | 0.9780 | 0.9513 | 1.0054 | 0.114117 | 0.307345 |
| CALD1 | astrocytes | Ast.3 | 0.9907 | 0.9684 | 1.0136 | 0.425138 | 0.531423 |
| CALD1 | astrocytes | Ast.4 | 1.0097 | 0.9916 | 1.0282 | 0.296267 | 0.423239 |
| CALD1 | astrocytes | Ast.5 | 0.9829 | 0.9607 | 1.0055 | 0.136929 | 0.307345 |
| CALD1 | astrocytes | Ast.6 | 1.0335 | 0.9877 | 1.0815 | 0.153673 | 0.307345 |
| CALD1 | astrocytes | Ast.7 | 1.0106 | 0.9310 | 1.0969 | 0.80143 | 0.80143 |
| CALD1 | astrocytes | Ast.8 | 0.9706 | 0.8770 | 1.0743 | 0.564644 | 0.627382 |
| CALD1 | astrocytes | Ast.9 | 0.8601 | 0.7870 | 0.9400 | 0.000885 | 0.008845 |
| CALD1 | astrocytes | Ast.10 | 1.0508 | 0.9734 | 1.1344 | 0.204071 | 0.340119 |
| CALD1 | endothelial | Arteriole | 1.0770 | 0.9089 | 1.2763 | 0.391631 | 0.617625 |
| CALD1 | endothelial | CD8+ T Cells | 0.7363 | 0.3729 | 1.4540 | 0.377888 | 0.617625 |
| CALD1 | endothelial | End.1 | 0.8587 | 0.7439 | 0.9914 | 0.037657 | 0.136202 |
| CALD1 | endothelial | End.2 | 0.9819 | 0.8399 | 1.1479 | 0.818833 | 0.864324 |
| CALD1 | endothelial | End.3 | 0.8152 | 0.6849 | 0.9702 | 0.021444 | 0.101859 |
| CALD1 | endothelial | End.4 | 0.9919 | 0.8969 | 1.0970 | 0.874365 | 0.874365 |
| CALD1 | endothelial | End.5 | 1.2410 | 0.5832 | 2.6407 | 0.575117 | 0.642778 |
| CALD1 | endothelial | Erythrocytes | 1.0822 | 0.8658 | 1.3526 | 0.487598 | 0.617625 |
| CALD1 | endothelial | Fib.1 | 1.6509 | 1.0159 | 2.6828 | 0.043011 | 0.136202 |
| CALD1 | endothelial | Fib.2 | 0.9386 | 0.8135 | 1.0829 | 0.385286 | 0.617625 |
| CALD1 | endothelial | Fib.3 | 1.1459 | 1.0233 | 1.2832 | 0.018291 | 0.101859 |
| CALD1 | endothelial | Macrophages | 8.1299 | 2.0065 | 32.9398 | 0.003329 | 0.063254 |
| CALD1 | endothelial | Neutrophils | 1.1958 | 0.7496 | 1.9076 | 0.453037 | 0.617625 |
| CALD1 | endothelial | NK Cells | 0.5782 | 0.1235 | 2.7071 | 0.486689 | 0.617625 |
| CALD1 | endothelial | Peri.1 | 1.0811 | 1.0152 | 1.1513 | 0.01512 | 0.101859 |

| | | | | | | | |
|---|---|---|---|---|---|---|---|
| CALD1 | endothelial | Peri.2 | 1.0185 | 0.9590 | 1.0818 | 0.550394 | 0.642778 |
| CALD1 | endothelial | SMC.1 | 1.0471 | 0.9666 | 1.1343 | 0.259771 | 0.548406 |
| CALD1 | endothelial | SMC.2 | 1.0860 | 0.9959 | 1.1843 | 0.061787 | 0.167708 |
| CALD1 | endothelial | Venule | 0.8826 | 0.7394 | 1.0534 | 0.166441 | 0.395298 |
| CALD1 | inhibitory | Inh.1 | 0.9173 | 0.8502 | 0.9897 | 0.025962 | 0.129416 |
| CALD1 | inhibitory | Inh.2 | 0.9707 | 0.9447 | 0.9975 | 0.032354 | 0.129416 |
| CALD1 | inhibitory | Inh.3 | 0.9657 | 0.9306 | 1.0020 | 0.06403 | 0.170748 |
| CALD1 | inhibitory | Inh.4 | 1.0445 | 0.9655 | 1.1300 | 0.277455 | 0.403571 |
| CALD1 | inhibitory | Inh.5 | 0.9771 | 0.9325 | 1.0239 | 0.331949 | 0.40866 |
| CALD1 | inhibitory | Inh.6 | 0.9940 | 0.9783 | 1.0099 | 0.455553 | 0.520633 |
| CALD1 | inhibitory | Inh.7 | 0.9760 | 0.9413 | 1.0120 | 0.189342 | 0.378684 |
| CALD1 | inhibitory | Inh.8 | 1.0029 | 0.9725 | 1.0344 | 0.852288 | 0.852288 |
| CALD1 | inhibitory | Inh.9 | 0.9705 | 0.9214 | 1.0222 | 0.258578 | 0.403571 |
| CALD1 | inhibitory | Inh.10 | 0.9934 | 0.9736 | 1.0135 | 0.515636 | 0.550012 |
| CALD1 | inhibitory | Inh.11 | 0.9634 | 0.9290 | 0.9990 | 0.043968 | 0.140698 |
| CALD1 | inhibitory | Inh.12 | 0.9671 | 0.9167 | 1.0202 | 0.220014 | 0.391136 |
| CALD1 | inhibitory | Inh.13 | 0.9332 | 0.8560 | 1.0173 | 0.116516 | 0.266322 |
| CALD1 | inhibitory | Inh.14 | 1.0608 | 0.9416 | 1.1950 | 0.332036 | 0.40866 |
| CALD1 | inhibitory | Inh.15 | 0.8664 | 0.8373 | 0.8964 | 1.58E-16 | 2.53E-15 |
| CALD1 | inhibitory | Inh.16 | 0.9373 | 0.8970 | 0.9794 | 0.003866 | 0.030931 |
| CALD1 | microglia | Macrophages | 1.1544 | 1.0311 | 1.2925 | 0.012697 | 0.114277 |
| CALD1 | microglia | Mic.1 | 1.0289 | 0.9060 | 1.1685 | 0.660264 | 0.894711 |
| CALD1 | microglia | Mic.2 | 0.9730 | 0.9410 | 1.0060 | 0.107314 | 0.444953 |
| CALD1 | microglia | Mic.3 | 0.9723 | 0.9360 | 1.0100 | 0.148318 | 0.444953 |
| CALD1 | microglia | Mic.4 | 0.9973 | 0.9452 | 1.0522 | 0.920134 | 0.945881 |
| CALD1 | microglia | Mic.5 | 0.9720 | 0.9386 | 1.0065 | 0.110781 | 0.444953 |
| CALD1 | microglia | Mic.6 | 0.9891 | 0.9445 | 1.0359 | 0.642682 | 0.894711 |
| CALD1 | microglia | Mic.7 | 0.9883 | 0.9568 | 1.0209 | 0.477523 | 0.894711 |
| CALD1 | microglia | Mic.8 | 0.9353 | 0.8910 | 0.9818 | 0.006919 | 0.114277 |
| CALD1 | microglia | Mic.9 | 0.9845 | 0.9176 | 1.0563 | 0.663279 | 0.894711 |
| CALD1 | microglia | Mic.10 | 0.9699 | 0.9060 | 1.0383 | 0.379168 | 0.894711 |
| CALD1 | microglia | Mic.11 | 0.8424 | 0.4872 | 1.4566 | 0.539404 | 0.894711 |
| CALD1 | microglia | Mic.12 | 0.9976 | 0.9301 | 1.0699 | 0.945881 | 0.945881 |
| CALD1 | microglia | Mic.13 | 0.9738 | 0.8478 | 1.1186 | 0.707856 | 0.894711 |
| CALD1 | microglia | Mic.14 | 0.9930 | 0.8828 | 1.1169 | 0.906517 | 0.945881 |
| CALD1 | microglia | Mic.15 | 0.9621 | 0.8792 | 1.0529 | 0.401198 | 0.894711 |
| CALD1 | microglia | Mic.16 | 0.8804 | 0.7429 | 1.0433 | 0.141426 | 0.444953 |
| CALD1 | microglia | Monocytes | 1.0295 | 0.8636 | 1.2273 | 0.745592 | 0.894711 |
| CALD1 | oligodendrocytes | Oli.1 | 1.0685 | 1.0271 | 1.1116 | 0.001023 | 0.006649 |
| CALD1 | oligodendrocytes | Oli.2 | 1.0304 | 1.0068 | 1.0545 | 0.011144 | 0.028973 |
| CALD1 | oligodendrocytes | Oli.3 | 1.0073 | 0.9614 | 1.0554 | 0.759944 | 0.759944 |
| CALD1 | oligodendrocytes | Oli.4 | 1.0075 | 0.9823 | 1.0334 | 0.561896 | 0.730465 |
| CALD1 | oligodendrocytes | Oli.5 | 1.1138 | 1.0301 | 1.2043 | 0.006856 | 0.022283 |
| CALD1 | oligodendrocytes | Oli.6 | 1.0078 | 0.9705 | 1.0466 | 0.686357 | 0.743553 |
| CALD1 | oligodendrocytes | Oli.7 | 1.0130 | 0.9535 | 1.0761 | 0.676144 | 0.743553 |
| CALD1 | oligodendrocytes | Oli.8 | 0.9798 | 0.9482 | 1.0124 | 0.221846 | 0.352107 |
| CALD1 | oligodendrocytes | Oli.9 | 1.0589 | 1.0169 | 1.1025 | 0.005524 | 0.022283 |

| | | | | | | | |
|---|---|---|---|---|---|---|---|
| CALD1 | oligodendrocytes | Oli.10 | 1.0260 | 1.0122 | 1.0399 | 0.000194 | 0.002527 |
| CALD1 | oligodendrocytes | Oli.11 | 0.9851 | 0.9692 | 1.0013 | 0.072175 | 0.134039 |
| CALD1 | oligodendrocytes | Oli.12 | 1.0262 | 1.0020 | 1.0509 | 0.033857 | 0.073357 |
| CALD1 | oligodendrocytes | Oli.13 | 1.0198 | 0.9867 | 1.0541 | 0.243766 | 0.352107 |
| CALD1 | cux2_plus | Exc.1 | 1.0667 | 1.0354 | 1.0989 | 2.12E-05 | 0.000148 |
| CALD1 | cux2_plus | Exc.2 | 0.9848 | 0.9694 | 1.0004 | 0.05572 | 0.078008 |
| CALD1 | cux2_plus | Exc.3 | 0.9802 | 0.9608 | 1.0000 | 0.050251 | 0.078008 |
| CALD1 | cux2_plus | Exc.4 | 0.9739 | 0.9587 | 0.9893 | 0.000952 | 0.003332 |
| CALD1 | cux2_plus | Exc.5 | 0.9879 | 0.9628 | 1.0137 | 0.355815 | 0.415118 |
| CALD1 | cux2_plus | Exc.6 | 0.9955 | 0.9796 | 1.0118 | 0.586533 | 0.586533 |
| CALD1 | cux2_plus | Exc.7 | 0.9647 | 0.9422 | 0.9878 | 0.002862 | 0.006677 |
| CALD1 | cux2_minus | Exc.8 | 0.9020 | 0.8820 | 0.9224 | 1.78E-19 | 1.6E-18 |
| CALD1 | cux2_minus | Exc.9 | 0.9766 | 0.9665 | 0.9867 | 7.51E-06 | 2.25E-05 |
| CALD1 | cux2_minus | Exc.10 | 0.9616 | 0.9334 | 0.9907 | 0.010104 | 0.012991 |
| CALD1 | cux2_minus | Exc.11 | 0.9404 | 0.9012 | 0.9814 | 0.004741 | 0.008534 |
| CALD1 | cux2_minus | Exc.12 | 0.9612 | 0.9109 | 1.0143 | 0.148911 | 0.167524 |
| CALD1 | cux2_minus | Exc.13 | 0.9143 | 0.8809 | 0.9490 | 2.35E-06 | 1.06E-05 |
| CALD1 | cux2_minus | Exc.14 | 0.9605 | 0.9316 | 0.9903 | 0.009629 | 0.012991 |
| CALD1 | cux2_minus | Exc.15 | 0.9015 | 0.8507 | 0.9553 | 0.000455 | 0.001024 |
| CALD1 | cux2_minus | Exc.16 | 0.9641 | 0.9019 | 1.0304 | 0.28133 | 0.28133 |

### Supplementary Table 8. Associations between candidate gene expression and infarct phenotypes in the ROSMAP dorsolateral prefrontal cortex in all participants and in participants without pathological AD

| | | All participants | | | | | Participants without pathological AD | | | | |
|---|---|---|---|---|---|---|---|---|---|---|---|
| **Gene** | **Infarct** | **OR** | **CI_L** | **CI_U** | **p** | **p fdr** | **OR** | **CI_L** | **CI_U** | **p** | **p fdr** |
| CALM3 | Acute Infarctions in Cortex, regardless of size | 0.6159 | 0.3535 | 1.0729 | 0.0870 | 0.4599 | 0.3770 | 0.1469 | 0.9674 | 0.0425 | 0.2246 |
| CALM3 | Acute Infarctions in Subcortex, regardless of size | 0.8202 | 0.4121 | 1.6322 | 0.5723 | 0.8120 | 0.4040 | 0.1242 | 1.3137 | 0.1319 | 0.4437 |
| CALM3 | Acute Infarctions, regardless of size/location | 0.6919 | 0.4232 | 1.1312 | 0.1420 | 0.6568 | 0.3968 | 0.1682 | 0.9364 | 0.0349 | 0.2195 |
| CALM3 | Chronic Infarctions in Brainstem, regardless of size | 3.7681 | 0.9670 | 14.6826 | 0.0559 | 0.3941 | 1.4253 | 0.0848 | 23.9452 | 0.8055 | 0.8943 |
| CALM3 | Chronic Infarctions in Cortex, regardless of size | 0.8338 | 0.5871 | 1.1840 | 0.3096 | 0.6738 | 0.9478 | 0.4961 | 1.8109 | 0.8711 | 0.8999 |
| CALM3 | Chronic Infarctions in Subcortex, regardless of size | 0.8334 | 0.6008 | 1.1561 | 0.2752 | 0.6738 | 0.6694 | 0.3657 | 1.2255 | 0.1933 | 0.5172 |
| CALM3 | Chronic infarctions, regardless of size/location | 0.8196 | 0.5999 | 1.1197 | 0.2113 | 0.6738 | 0.8368 | 0.4760 | 1.4713 | 0.5361 | 0.8504 |
| CALM3 | Chronic microinfarcts (regardless of location) | 0.9150 | 0.6476 | 1.2928 | 0.6145 | 0.8120 | 0.8928 | 0.4710 | 1.6922 | 0.7281 | 0.8943 |
| CALM3 | Gross Acute Infarctions in Cortex | 0.4025 | 0.2019 | 0.8025 | 0.0097 | 0.2923 | 0.1554 | 0.0475 | 0.5083 | 0.0021 | 0.0389 |
| CALM3 | Gross Acute Infarctions in Subcortex | 0.5992 | 0.2330 | 1.5409 | 0.2879 | 0.6738 | 0.1261 | 0.0254 | 0.6255 | 0.0113 | 0.1221 |
| CALM3 | Gross Acute Infarctions, any location | 0.4616 | 0.2465 | 0.8643 | 0.0158 | 0.2923 | 0.1439 | 0.0486 | 0.4258 | 0.0005 | 0.0185 |
| CALM3 | Gross Infarctions in Brainstem, regardless of age | 1.9256 | 0.4015 | 9.2347 | 0.4127 | 0.7635 | 0.7575 | 0.0888 | 6.4604 | 0.7995 | 0.8943 |
| CALM3 | Gross Infarctions in Cortex, regardless of age | 0.6946 | 0.4725 | 1.0213 | 0.0639 | 0.3941 | 0.3963 | 0.1906 | 0.8243 | 0.0132 | 0.1221 |
| CALM3 | Gross Subacute Infarctions in Subcortex | 1.3132 | 0.6901 | 2.4991 | 0.4065 | 0.7635 | 0.8438 | 0.2580 | 2.7597 | 0.7787 | 0.8943 |
| CALM3 | Gross Subacute Infarctions, any location | 1.1585 | 0.6921 | 1.9391 | 0.5757 | 0.8120 | 0.5913 | 0.2380 | 1.4687 | 0.2576 | 0.5820 |
| CALM3 | Gross chronic infarctions in cortex | 0.6338 | 0.4030 | 0.9968 | 0.0487 | 0.3941 | 0.7485 | 0.3122 | 1.7945 | 0.5161 | 0.8504 |
| CALM3 | Gross chronic infarctions in subcortex | 0.8064 | 0.5701 | 1.1406 | 0.2238 | 0.6738 | 0.6799 | 0.3589 | 1.2881 | 0.2367 | 0.5820 |
| CALM3 | Gross chronic infarctions, regardless of location | 0.6866 | 0.4940 | 0.9544 | 0.0247 | 0.3046 | 0.6734 | 0.3700 | 1.2257 | 0.1957 | 0.5172 |
| CALM3 | Gross infarctions in subcortex, regardless of age | 0.8654 | 0.6228 | 1.2026 | 0.3892 | 0.7635 | 0.5432 | 0.2950 | 1.0002 | 0.0501 | 0.2317 |
| CALM3 | Gross subacute infarctions in cortex | 1.1423 | 0.5624 | 2.3202 | 0.7129 | 0.8904 | 0.4913 | 0.1399 | 1.7252 | 0.2674 | 0.5820 |
| CALM3 | Infarctions in Brainstem, regardless of size/age | 1.3825 | 0.4632 | 4.1263 | 0.5616 | 0.8120 | 0.6723 | 0.1013 | 4.4603 | 0.6809 | 0.8852 |
| CALM3 | Infarctions in Cortex, regardless of size/age | 0.8082 | 0.5828 | 1.1207 | 0.2016 | 0.6738 | 0.6136 | 0.3377 | 1.1149 | 0.1089 | 0.4029 |
| CALM3 | Infarctions in Subcortex, regardless of size/age | 0.8318 | 0.6068 | 1.1404 | 0.2527 | 0.6738 | 0.5365 | 0.3001 | 0.9589 | 0.0356 | 0.2195 |
| CALM3 | Micro Acute Infarctions in Cortex | 1.1026 | 0.5053 | 2.4060 | 0.8062 | 0.8904 | 1.3774 | 0.3548 | 5.3479 | 0.6436 | 0.8852 |
| CALM3 | Micro Acute Infarctions in Subcortex | 1.0752 | 0.4343 | 2.6617 | 0.8754 | 0.9254 | 0.9861 | 0.2131 | 4.5632 | 0.9857 | 0.9857 |
| CALM3 | Micro Acute Infarctions, regardless of location | 1.1898 | 0.6269 | 2.2584 | 0.5950 | 0.8120 | 1.2890 | 0.4116 | 4.0369 | 0.6629 | 0.8852 |
| CALM3 | Micro Chronic Infarctions in Cortex | 1.0511 | 0.6989 | 1.5806 | 0.8108 | 0.8904 | 0.9189 | 0.4399 | 1.9191 | 0.8218 | 0.8943 |
| CALM3 | Micro Chronic Infarctions in Subcortex | 0.8589 | 0.5464 | 1.3500 | 0.5097 | 0.8120 | 0.7393 | 0.3155 | 1.7324 | 0.4869 | 0.8504 |
| CALM3 | Micro Infarctions in Brainstem, regardless of age | 1.0304 | 0.2323 | 4.5707 | 0.9686 | 0.9903 | 0.4539 | 0.0089 | 23.1799 | 0.6938 | 0.8852 |

| | | | | | | | | | | | |
|---|---|---|---|---|---|---|---|---|---|---|---|
| CALM3 | Micro Infarctions in Subcortex, regardless of age | 0.9012 | 0.6081 | 1.3356 | 0.6044 | 0.8120 | 0.8115 | 0.4013 | 1.6408 | 0.5609 | 0.8504 |
| CALM3 | Micro Subacute Infarctions in Subcortex | 0.8067 | 0.3985 | 1.6330 | 0.5505 | 0.8120 | 0.9128 | 0.2914 | 2.8595 | 0.8756 | 0.8999 |
| CALM3 | Micro subacute infarctions in cortex | 0.6229 | 0.2705 | 1.4344 | 0.2660 | 0.6738 | 0.3871 | 0.0972 | 1.5412 | 0.1782 | 0.5172 |
| CALM3 | Micro subacute infarctions, regardless of age | 0.9478 | 0.6511 | 1.3797 | 0.7796 | 0.8904 | 0.8250 | 0.4214 | 1.6150 | 0.5746 | 0.8504 |
| CALM3 | Micro subacute infarctions, regardless of location | 0.7515 | 0.4379 | 1.2895 | 0.2997 | 0.6738 | 0.6907 | 0.2730 | 1.7477 | 0.4347 | 0.8465 |
| CALM3 | Subacute Infarctions in Cortex, regardless of size | 0.9187 | 0.5233 | 1.6128 | 0.7678 | 0.8904 | 0.4045 | 0.1510 | 1.0831 | 0.0717 | 0.2948 |
| CALM3 | Subacute Infarctions in Subcortex, regardless of size | 0.9968 | 0.5948 | 1.6704 | 0.9903 | 0.9903 | 0.7379 | 0.3027 | 1.7989 | 0.5038 | 0.8504 |
| CALM3 | Subacute Infarctions, regardless of size/location | 1.0497 | 0.6939 | 1.5882 | 0.8182 | 0.8904 | 0.6740 | 0.3245 | 1.4000 | 0.2902 | 0.5965 |
| POMP | Acute Infarctions in Cortex, regardless of size | 0.9750 | 0.4227 | 2.2490 | 0.9526 | 0.9804 | 1.0085 | 0.2715 | 3.7461 | 0.9899 | 0.9899 |
| POMP | Acute Infarctions in Subcortex, regardless of size | 3.5895 | 1.3081 | 9.8493 | 0.0131 | 0.4847 | 5.1236 | 1.0492 | 25.0219 | 0.0435 | 0.3811 |
| POMP | Acute Infarctions, regardless of size/location | 1.1628 | 0.5555 | 2.4341 | 0.6889 | 0.9804 | 1.2513 | 0.3824 | 4.0940 | 0.7109 | 0.8485 |
| POMP | Chronic Infarctions in Brainstem, regardless of size | 1.7865 | 0.1754 | 18.1917 | 0.6241 | 0.9804 | 15.0113 | 0.4974 | 453.0306 | 0.1192 | 0.5310 |
| POMP | Chronic Infarctions in Cortex, regardless of size | 1.2156 | 0.7170 | 2.0608 | 0.4685 | 0.9804 | 1.4448 | 0.5853 | 3.5665 | 0.4248 | 0.7362 |
| POMP | Chronic Infarctions in Subcortex, regardless of size | 1.1242 | 0.6871 | 1.8394 | 0.6412 | 0.9804 | 0.8683 | 0.3744 | 2.0135 | 0.7421 | 0.8572 |
| POMP | Chronic infarctions, regardless of size/location | 1.2417 | 0.7761 | 1.9864 | 0.3666 | 0.9804 | 1.4470 | 0.6564 | 3.1902 | 0.3596 | 0.7362 |
| POMP | Chronic microinfarcts (regardless of location) | 1.3527 | 0.8025 | 2.2803 | 0.2568 | 0.9502 | 2.9776 | 1.2039 | 7.3646 | 0.0182 | 0.3811 |
| POMP | Gross Acute Infarctions in Cortex | 1.5238 | 0.5333 | 4.3541 | 0.4317 | 0.9804 | 1.0364 | 0.1977 | 5.4340 | 0.9663 | 0.9899 |
| POMP | Gross Acute Infarctions in Subcortex | 4.0878 | 1.0469 | 15.9618 | 0.0429 | 0.5809 | 5.1591 | 0.5922 | 44.9439 | 0.1374 | 0.5310 |
| POMP | Gross Acute Infarctions, any location | 2.2122 | 0.8630 | 5.6706 | 0.0983 | 0.5809 | 1.6294 | 0.3718 | 7.1408 | 0.5173 | 0.7362 |
| POMP | Gross Infarctions in Brainstem, regardless of age | 0.9230 | 0.0788 | 10.8115 | 0.9491 | 0.9804 | 1.5723 | 0.0814 | 30.3708 | 0.7645 | 0.8572 |
| POMP | Gross Infarctions in Cortex, regardless of age | 1.0884 | 0.6113 | 1.9377 | 0.7735 | 0.9804 | 0.7749 | 0.2827 | 2.1243 | 0.6202 | 0.8196 |
| POMP | Gross Subacute Infarctions in Subcortex | 0.9794 | 0.3687 | 2.6013 | 0.9666 | 0.9804 | 0.1951 | 0.0355 | 1.0727 | 0.0602 | 0.3811 |
| POMP | Gross Subacute Infarctions, any location | 0.7767 | 0.3565 | 1.6920 | 0.5246 | 0.9804 | 0.2700 | 0.0728 | 1.0015 | 0.0503 | 0.3811 |
| POMP | Gross chronic infarctions in cortex | 1.2290 | 0.6232 | 2.4236 | 0.5517 | 0.9804 | 0.7567 | 0.2212 | 2.5891 | 0.6569 | 0.8290 |
| POMP | Gross chronic infarctions in subcortex | 1.1541 | 0.6853 | 1.9436 | 0.5898 | 0.9804 | 0.7754 | 0.3175 | 1.8935 | 0.5766 | 0.7902 |
| POMP | Gross chronic infarctions, regardless of location | 1.2049 | 0.7383 | 1.9664 | 0.4557 | 0.9804 | 0.9418 | 0.4098 | 2.1643 | 0.8877 | 0.9384 |
| POMP | Gross infarctions in subcortex, regardless of age | 1.4322 | 0.8709 | 2.3551 | 0.1570 | 0.7141 | 0.7539 | 0.3243 | 1.7523 | 0.5115 | 0.7362 |
| POMP | Gross subacute infarctions in cortex | 0.3888 | 0.1351 | 1.1183 | 0.0797 | 0.5809 | 0.4400 | 0.0732 | 2.6448 | 0.3697 | 0.7362 |
| POMP | Infarctions in Brainstem, regardless of size/age | 1.3781 | 0.2613 | 7.2691 | 0.7054 | 0.9804 | 2.9566 | 0.2312 | 37.8147 | 0.4045 | 0.7362 |
| POMP | Infarctions in Cortex, regardless of size/age | 0.9499 | 0.5814 | 1.5522 | 0.8376 | 0.9804 | 1.3505 | 0.5915 | 3.0835 | 0.4756 | 0.7362 |
| POMP | Infarctions in Subcortex, regardless of size/age | 1.2579 | 0.7820 | 2.0234 | 0.3441 | 0.9804 | 0.7496 | 0.3374 | 1.6654 | 0.4791 | 0.7362 |
| POMP | Micro Acute Infarctions in Cortex | 1.0803 | 0.3323 | 3.5127 | 0.8978 | 0.9804 | 1.9759 | 0.3070 | 12.7179 | 0.4734 | 0.7362 |
| POMP | Micro Acute Infarctions in Subcortex | 3.6621 | 0.9856 | 13.6069 | 0.0526 | 0.5809 | 6.2683 | 0.8483 | 46.3188 | 0.0721 | 0.3811 |
| POMP | Micro Acute Infarctions, regardless of location | 1.4705 | 0.5589 | 3.8690 | 0.4347 | 0.9804 | 2.1504 | 0.4493 | 10.2921 | 0.3378 | 0.7362 |

| | | | | | | | | | | | |
|---|---|---|---|---|---|---|---|---|---|---|---|
| POMP | Micro Chronic Infarctions in Cortex | 1.2723 | 0.6871 | 2.3558 | 0.4436 | 0.9804 | 2.6473 | 0.9487 | 7.3869 | 0.0630 | 0.3811 |
| POMP | Micro Chronic Infarctions in Subcortex | 1.7431 | 0.8819 | 3.4453 | 0.1099 | 0.5809 | 3.0602 | 0.9457 | 9.9031 | 0.0619 | 0.3811 |
| POMP | Micro Infarctions in Brainstem, regardless of age | 1.9051 | 0.2075 | 17.4940 | 0.5689 | 0.9804 | 18.0880 | 0.1666 | ######## | 0.2260 | 0.6432 |
| POMP | Micro Infarctions in Subcortex, regardless of age | 1.7309 | 0.9547 | 3.1383 | 0.0707 | 0.5809 | 1.9156 | 0.7189 | 5.1041 | 0.1936 | 0.5969 |
| POMP | Micro Subacute Infarctions in Subcortex | 1.0134 | 0.3501 | 2.9331 | 0.9804 | 0.9804 | 0.5330 | 0.1057 | 2.6892 | 0.4461 | 0.7362 |
| POMP | Micro subacute infarctions in cortex | 0.8767 | 0.2480 | 3.0997 | 0.8382 | 0.9804 | 0.6536 | 0.0911 | 4.6877 | 0.6722 | 0.8290 |
| POMP | Micro subacute infarctions, regardless of age | 1.0717 | 0.6084 | 1.8878 | 0.8105 | 0.9804 | 2.0132 | 0.7884 | 5.1410 | 0.1435 | 0.5310 |
| POMP | Micro subacute infarctions, regardless of location | 0.9320 | 0.4134 | 2.1008 | 0.8651 | 0.9804 | 0.8654 | 0.2353 | 3.1824 | 0.8277 | 0.9007 |
| POMP | Subacute Infarctions in Cortex, regardless of size | 0.5560 | 0.2387 | 1.2952 | 0.1737 | 0.7141 | 0.6288 | 0.1566 | 2.5244 | 0.5129 | 0.7362 |
| POMP | Subacute Infarctions in Subcortex, regardless of size | 1.0294 | 0.4724 | 2.2429 | 0.9419 | 0.9804 | 0.4077 | 0.1143 | 1.4550 | 0.1669 | 0.5614 |
| POMP | Subacute Infarctions, regardless of size/location | 0.8704 | 0.4659 | 1.6263 | 0.6634 | 0.9804 | 0.5869 | 0.2092 | 1.6469 | 0.3114 | 0.7362 |
| COL4A2 | Acute Infarctions in Cortex, regardless of size | 2.0565 | 1.3896 | 3.0435 | 0.0003 | 0.0022 | 1.9973 | 1.1261 | 3.5424 | 0.0180 | 0.1665 |
| COL4A2 | Acute Infarctions in Subcortex, regardless of size | 2.4818 | 1.5505 | 3.9725 | 0.0002 | 0.0019 | 1.7977 | 0.8784 | 3.6790 | 0.1084 | 0.6685 |
| COL4A2 | Acute Infarctions, regardless of size/location | 2.2479 | 1.5827 | 3.1926 | 0.0000 | <0.0001 | 1.9399 | 1.1454 | 3.2854 | 0.0137 | 0.1665 |
| COL4A2 | Chronic Infarctions in Brainstem, regardless of size | 0.8968 | 0.2718 | 2.9593 | 0.8581 | 0.9729 | 0.6013 | 0.0834 | 4.3350 | 0.6138 | 0.9296 |
| COL4A2 | Chronic Infarctions in Cortex, regardless of size | 0.9235 | 0.7078 | 1.2050 | 0.5577 | 0.8254 | 0.9451 | 0.6173 | 1.4469 | 0.7951 | 0.9490 |
| COL4A2 | Chronic Infarctions in Subcortex, regardless of size | 0.9450 | 0.7377 | 1.2105 | 0.6544 | 0.8647 | 0.8598 | 0.5778 | 1.2794 | 0.4563 | 0.9296 |
| COL4A2 | Chronic infarctions, regardless of size/location | 0.8787 | 0.6940 | 1.1126 | 0.2828 | 0.5813 | 0.8254 | 0.5691 | 1.1970 | 0.3116 | 0.9296 |
| COL4A2 | Chronic microinfarcts (regardless of location) | 0.9968 | 0.7675 | 1.2947 | 0.9809 | 0.9870 | 0.8213 | 0.5362 | 1.2581 | 0.3657 | 0.9296 |
| COL4A2 | Gross Acute Infarctions in Cortex | 2.3514 | 1.4547 | 3.8008 | 0.0005 | 0.0031 | 2.0576 | 1.0160 | 4.1669 | 0.0450 | 0.3330 |
| COL4A2 | Gross Acute Infarctions in Subcortex | 3.8382 | 2.0823 | 7.0747 | 0.0000 | <0.0001 | 4.9293 | 1.9957 | 12.1751 | 0.0005 | 0.0185 |
| COL4A2 | Gross Acute Infarctions, any location | 2.5523 | 1.6518 | 3.9437 | 0.0000 | <0.0001 | 2.1943 | 1.1580 | 4.1583 | 0.0160 | 0.1665 |
| COL4A2 | Gross Infarctions in Brainstem, regardless of age | 1.4931 | 0.4659 | 4.7857 | 0.5000 | 0.8254 | 1.4947 | 0.4019 | 5.5593 | 0.5487 | 0.9296 |
| COL4A2 | Gross Infarctions in Cortex, regardless of age | 1.0198 | 0.7639 | 1.3616 | 0.8940 | 0.9729 | 1.1577 | 0.7283 | 1.8402 | 0.5358 | 0.9296 |
| COL4A2 | Gross Subacute Infarctions in Subcortex | 0.9955 | 0.6096 | 1.6257 | 0.9856 | 0.9870 | 0.8211 | 0.3699 | 1.8228 | 0.6281 | 0.9296 |
| COL4A2 | Gross Subacute Infarctions, any location | 1.0482 | 0.7104 | 1.5465 | 0.8125 | 0.9729 | 1.0107 | 0.5580 | 1.8309 | 0.9719 | 0.9954 |
| COL4A2 | Gross chronic infarctions in cortex | 0.7857 | 0.5541 | 1.1141 | 0.1758 | 0.5069 | 0.8751 | 0.4890 | 1.5661 | 0.6533 | 0.9297 |
| COL4A2 | Gross chronic infarctions in subcortex | 0.9241 | 0.7105 | 1.2018 | 0.5558 | 0.8254 | 0.8364 | 0.5479 | 1.2766 | 0.4076 | 0.9296 |
| COL4A2 | Gross chronic infarctions, regardless of location | 0.8163 | 0.6367 | 1.0466 | 0.1095 | 0.3683 | 0.8357 | 0.5633 | 1.2398 | 0.3724 | 0.9296 |
| COL4A2 | Gross infarctions in subcortex, regardless of age | 1.0656 | 0.8315 | 1.3655 | 0.6156 | 0.8436 | 1.0307 | 0.6962 | 1.5259 | 0.8799 | 0.9604 |
| COL4A2 | Gross subacute infarctions in cortex | 0.8299 | 0.4791 | 1.4374 | 0.5058 | 0.8254 | 0.8751 | 0.3770 | 2.0314 | 0.7562 | 0.9490 |
| COL4A2 | Infarctions in Brainstem, regardless of size/age | 0.7952 | 0.3366 | 1.8783 | 0.6012 | 0.8436 | 0.9730 | 0.2793 | 3.3903 | 0.9658 | 0.9954 |
| COL4A2 | Infarctions in Cortex, regardless of size/age | 1.0940 | 0.8556 | 1.3987 | 0.4739 | 0.8254 | 1.1275 | 0.7673 | 1.6567 | 0.5411 | 0.9296 |
| COL4A2 | Infarctions in Subcortex, regardless of size/age | 1.1525 | 0.9084 | 1.4621 | 0.2425 | 0.5452 | 1.1321 | 0.7805 | 1.6420 | 0.5132 | 0.9296 |

| | | | | | | | | | | | |
|---|---|---|---|---|---|---|---|---|---|---|---|
| COL4A2 | Micro Acute Infarctions in Cortex | 1.7027 | 0.9795 | 2.9599 | 0.0592 | 0.2738 | 1.7449 | 0.7699 | 3.9546 | 0.1823 | 0.8037 |
| COL4A2 | Micro Acute Infarctions in Subcortex | 1.7843 | 0.9453 | 3.3680 | 0.0740 | 0.2738 | 0.7667 | 0.2708 | 2.1711 | 0.6169 | 0.9296 |
| COL4A2 | Micro Acute Infarctions, regardless of location | 1.6000 | 1.0094 | 2.5360 | 0.0456 | 0.2410 | 1.0676 | 0.5089 | 2.2394 | 0.8627 | 0.9604 |
| COL4A2 | Micro Chronic Infarctions in Cortex | 0.9974 | 0.7322 | 1.3587 | 0.9870 | 0.9870 | 0.8571 | 0.5248 | 1.3999 | 0.5379 | 0.9296 |
| COL4A2 | Micro Chronic Infarctions in Subcortex | 0.9315 | 0.6603 | 1.3142 | 0.6863 | 0.8756 | 0.6686 | 0.3718 | 1.2024 | 0.1789 | 0.8037 |
| COL4A2 | Micro Infarctions in Brainstem, regardless of age | 0.4396 | 0.1317 | 1.4673 | 0.1814 | 0.5069 | 0.1596 | 0.0099 | 2.5695 | 0.1955 | 0.8037 |
| COL4A2 | Micro Infarctions in Subcortex, regardless of age | 1.1990 | 0.8938 | 1.6084 | 0.2260 | 0.5452 | 0.9392 | 0.5909 | 1.4928 | 0.7907 | 0.9490 |
| COL4A2 | Micro Subacute Infarctions in Subcortex | 1.5972 | 0.9651 | 2.6433 | 0.0685 | 0.2738 | 1.3545 | 0.6615 | 2.7732 | 0.4066 | 0.9296 |
| COL4A2 | Micro subacute infarctions in cortex | 1.2222 | 0.6589 | 2.2674 | 0.5244 | 0.8254 | 0.8248 | 0.3225 | 2.1092 | 0.6876 | 0.9415 |
| COL4A2 | Micro subacute infarctions, regardless of age | 1.2058 | 0.9104 | 1.5969 | 0.1918 | 0.5069 | 1.1370 | 0.7359 | 1.7566 | 0.5630 | 0.9296 |
| COL4A2 | Micro subacute infarctions, regardless of location | 1.2628 | 0.8481 | 1.8803 | 0.2505 | 0.5452 | 1.0466 | 0.5721 | 1.9148 | 0.8825 | 0.9604 |
| COL4A2 | Subacute Infarctions in Cortex, regardless of size | 0.9663 | 0.6303 | 1.4813 | 0.8750 | 0.9729 | 0.8414 | 0.4354 | 1.6262 | 0.6075 | 0.9296 |
| COL4A2 | Subacute Infarctions in Subcortex, regardless of size | 1.2064 | 0.8221 | 1.7702 | 0.3376 | 0.6574 | 1.1143 | 0.6267 | 1.9813 | 0.7125 | 0.9415 |
| COL4A2 | Subacute Infarctions, regardless of size/location | 1.0261 | 0.7504 | 1.4030 | 0.8720 | 0.9729 | 0.9986 | 0.6198 | 1.6090 | 0.9954 | 0.9954 |
| CALD1 | Acute Infarctions in Cortex, regardless of size | 1.6854 | 0.9245 | 3.0727 | 0.0884 | 0.3271 | 7.6448 | 2.6526 | 22.0322 | 0.0002 | 0.0019 |
| CALD1 | Acute Infarctions in Subcortex, regardless of size | 1.9047 | 0.9088 | 3.9917 | 0.0879 | 0.3271 | 4.6357 | 1.2834 | 16.7448 | 0.0192 | 0.0789 |
| CALD1 | Acute Infarctions, regardless of size/location | 1.7333 | 1.0170 | 2.9539 | 0.0427 | 0.2468 | 6.4690 | 2.4624 | 16.9943 | 0.0002 | 0.0019 |
| CALD1 | Chronic Infarctions in Brainstem, regardless of size | 0.3780 | 0.0676 | 2.1151 | 0.2682 | 0.7287 | 0.6205 | 0.0280 | 13.7545 | 0.7627 | 0.8063 |
| CALD1 | Chronic Infarctions in Cortex, regardless of size | 1.0445 | 0.7123 | 1.5316 | 0.8235 | 0.9165 | 1.5689 | 0.7725 | 3.1865 | 0.2128 | 0.3347 |
| CALD1 | Chronic Infarctions in Subcortex, regardless of size | 1.2008 | 0.8400 | 1.7167 | 0.3156 | 0.7287 | 1.9175 | 0.9881 | 3.7213 | 0.0543 | 0.1568 |
| CALD1 | Chronic infarctions, regardless of size/location | 1.1432 | 0.8130 | 1.6075 | 0.4414 | 0.7287 | 1.8019 | 0.9663 | 3.3601 | 0.0640 | 0.1691 |
| CALD1 | Chronic microinfarcts (regardless of location) | 0.9038 | 0.6188 | 1.3202 | 0.6010 | 0.8553 | 1.3224 | 0.6582 | 2.6569 | 0.4325 | 0.5334 |
| CALD1 | Gross Acute Infarctions in Cortex | 2.1404 | 1.0124 | 4.5255 | 0.0467 | 0.2468 | 11.8854 | 3.1848 | 44.3552 | 0.0002 | 0.0019 |
| CALD1 | Gross Acute Infarctions in Subcortex | 3.8806 | 1.4451 | 10.4212 | 0.0071 | 0.2146 | 8.4356 | 1.4612 | 48.7002 | 0.0171 | 0.0789 |
| CALD1 | Gross Acute Infarctions, any location | 2.3373 | 1.1886 | 4.5961 | 0.0140 | 0.2146 | 9.9481 | 3.0053 | 32.9306 | 0.0002 | 0.0019 |
| CALD1 | Gross Infarctions in Brainstem, regardless of age | 1.1316 | 0.1907 | 6.7136 | 0.8917 | 0.9165 | 3.0184 | 0.3044 | 29.9270 | 0.3452 | 0.4404 |
| CALD1 | Gross Infarctions in Cortex, regardless of age | 1.6620 | 1.0926 | 2.5280 | 0.0174 | 0.2146 | 4.2117 | 1.8677 | 9.4974 | 0.0005 | 0.0037 |
| CALD1 | Gross Subacute Infarctions in Subcortex | 1.0833 | 0.5337 | 2.1989 | 0.8246 | 0.9165 | 0.7988 | 0.2185 | 2.9204 | 0.7342 | 0.7990 |
| CALD1 | Gross Subacute Infarctions, any location | 1.3057 | 0.7439 | 2.2918 | 0.3527 | 0.7287 | 1.9002 | 0.7065 | 5.1107 | 0.2034 | 0.3347 |
| CALD1 | Gross chronic infarctions in cortex | 1.6938 | 1.0377 | 2.7649 | 0.0350 | 0.2468 | 2.9315 | 1.1243 | 7.6436 | 0.0278 | 0.1009 |
| CALD1 | Gross chronic infarctions in subcortex | 1.3392 | 0.9174 | 1.9550 | 0.1302 | 0.4015 | 1.8233 | 0.9067 | 3.6665 | 0.0919 | 0.1889 |
| CALD1 | Gross chronic infarctions, regardless of location | 1.4477 | 1.0134 | 2.0683 | 0.0418 | 0.2468 | 2.0756 | 1.0733 | 4.0139 | 0.0300 | 0.1009 |
| CALD1 | Gross infarctions in subcortex, regardless of age | 1.3789 | 0.9616 | 1.9773 | 0.0806 | 0.3271 | 1.7774 | 0.9177 | 3.4423 | 0.0881 | 0.1889 |
| CALD1 | Gross subacute infarctions in cortex | 1.4386 | 0.6656 | 3.1093 | 0.3550 | 0.7287 | 1.3883 | 0.3521 | 5.4735 | 0.6393 | 0.7449 |

| | | | | | | | | | | | |
|---|---|---|---|---|---|---|---|---|---|---|---|
| CALD1 | Infarctions in Brainstem, regardless of size/age | 0.7761 | 0.2295 | 2.6245 | 0.6834 | 0.9062 | 2.9408 | 0.3853 | 22.4436 | 0.2982 | 0.3941 |
| CALD1 | Infarctions in Cortex, regardless of size/age | 1.2011 | 0.8408 | 1.7156 | 0.3139 | 0.7287 | 2.6876 | 1.3815 | 5.2283 | 0.0036 | 0.0222 |
| CALD1 | Infarctions in Subcortex, regardless of size/age | 1.3294 | 0.9410 | 1.8782 | 0.1063 | 0.3576 | 2.3312 | 1.2321 | 4.4109 | 0.0093 | 0.0492 |
| CALD1 | Micro Acute Infarctions in Cortex | 1.0979 | 0.4673 | 2.5797 | 0.8303 | 0.9165 | 3.4097 | 0.7907 | 14.7035 | 0.1000 | 0.1947 |
| CALD1 | Micro Acute Infarctions in Subcortex | 0.9190 | 0.3393 | 2.4890 | 0.8680 | 0.9165 | 3.0777 | 0.5941 | 15.9445 | 0.1804 | 0.3178 |
| CALD1 | Micro Acute Infarctions, regardless of location | 0.8642 | 0.4262 | 1.7523 | 0.6858 | 0.9062 | 2.3756 | 0.6894 | 8.1855 | 0.1704 | 0.3152 |
| CALD1 | Micro Chronic Infarctions in Cortex | 0.7929 | 0.5058 | 1.2429 | 0.3116 | 0.7287 | 1.2076 | 0.5412 | 2.6947 | 0.6450 | 0.7449 |
| CALD1 | Micro Chronic Infarctions in Subcortex | 1.0978 | 0.6701 | 1.7985 | 0.7110 | 0.9071 | 1.6525 | 0.6539 | 4.1759 | 0.2883 | 0.3941 |
| CALD1 | Micro Infarctions in Brainstem, regardless of age | 0.5668 | 0.1090 | 2.9472 | 0.4997 | 0.7704 | 2.5725 | 0.0360 | 183.6816 | 0.6644 | 0.7449 |
| CALD1 | Micro Infarctions in Subcortex, regardless of age | 1.1787 | 0.7672 | 1.8111 | 0.4530 | 0.7287 | 2.0249 | 0.9352 | 4.3844 | 0.0735 | 0.1700 |
| CALD1 | Micro Subacute Infarctions in Subcortex | 1.3408 | 0.6234 | 2.8834 | 0.4529 | 0.7287 | 1.0144 | 0.2919 | 3.5244 | 0.9821 | 0.9821 |
| CALD1 | Micro subacute infarctions in cortex | 1.0200 | 0.4078 | 2.5511 | 0.9663 | 0.9663 | 2.4884 | 0.5523 | 11.2119 | 0.2352 | 0.3347 |
| CALD1 | Micro subacute infarctions, regardless of age | 0.9351 | 0.6196 | 1.4112 | 0.7493 | 0.9165 | 2.0609 | 0.9843 | 4.3152 | 0.0551 | 0.1568 |
| CALD1 | Micro subacute infarctions, regardless of location | 1.0450 | 0.5795 | 1.8843 | 0.8838 | 0.9165 | 1.8566 | 0.6763 | 5.0970 | 0.2298 | 0.3347 |
| CALD1 | Subacute Infarctions in Cortex, regardless of size | 1.2667 | 0.6864 | 2.3375 | 0.4494 | 0.7287 | 1.9406 | 0.6661 | 5.6536 | 0.2242 | 0.3347 |
| CALD1 | Subacute Infarctions in Subcortex, regardless of size | 1.2858 | 0.7325 | 2.2571 | 0.3813 | 0.7287 | 1.0559 | 0.3998 | 2.7886 | 0.9126 | 0.9380 |
| CALD1 | Subacute Infarctions, regardless of size/location | 1.1562 | 0.7352 | 1.8184 | 0.5298 | 0.7841 | 2.0851 | 0.9373 | 4.6384 | 0.0717 | 0.1700 |

### Supplementary Table 9. Associations between cell type-specific candidate gene expression and infarct phenotypes in the ROSMAP dorsolateral prefrontal cortex

| gene | celltype | cluster | infarct | OR | CI_L | CI_U | p | p_fdr |
|---|---|---|---|---|---|---|---|---|
| CALM3 | astrocytes | Ast.1 | Acute Infarctions regardless of size/location | 1.0374 | 1.0058 | 1.0699 | 0.0198723 | 0.0434707 |
| CALM3 | astrocytes | Ast.1 | Chronic Infarctions in Cortex regardless of size | 0.9397 | 0.9228 | 0.9568 | 1.58E-11 | 1.84E-10 |
| CALM3 | astrocytes | Ast.1 | Chronic Infarctions in Subcortex regardless of size | 1.0337 | 1.0173 | 1.0504 | 4.85E-05 | 0.0002122 |
| CALM3 | astrocytes | Ast.1 | Chronic infarctions regardless of size/location | 0.9776 | 0.9624 | 0.9931 | 0.0046713 | 0.0125765 |
| CALM3 | astrocytes | Ast.1 | Gross Chronic Infarctions in Brainstem | 0.8707 | 0.8331 | 0.9099 | 7.14E-10 | 5.00E-09 |
| CALM3 | astrocytes | Ast.1 | Gross Infarctions in Brainstem regardless of age | 0.8994 | 0.8648 | 0.9354 | 1.21E-07 | 6.20E-07 |
| CALM3 | astrocytes | Ast.1 | Gross Infarctions in Cortex regardless of age | 0.9783 | 0.9599 | 0.9971 | 0.0241016 | 0.049621 |
| CALM3 | astrocytes | Ast.1 | Gross chronic infarctions in subcortex | 1.0469 | 1.0293 | 1.0648 | 1.24E-07 | 6.20E-07 |
| CALM3 | astrocytes | Ast.1 | Gross infarctions in subcortex regardless of age | 1.0263 | 1.0097 | 1.0432 | 0.001797 | 0.0052411 |
| CALM3 | astrocytes | Ast.1 | Gross subacute infarctions in cortex | 0.9608 | 0.93 | 0.9927 | 0.0163508 | 0.0381518 |
| CALM3 | astrocytes | Ast.1 | Infarctions in Cortex regardless of size/age | 0.9467 | 0.9308 | 0.9629 | 2.55E-10 | 2.23E-09 |
| CALM3 | astrocytes | Ast.1 | Micro Acute Infarctions regardless of location | 1.1977 | 1.1379 | 1.2606 | 4.85E-12 | 8.49E-11 |
| CALM3 | astrocytes | Ast.1 | Micro Chronic Infarctions in Cortex | 0.96 | 0.9392 | 0.9813 | 0.000266 | 0.0010343 |
| CALM3 | astrocytes | Ast.1 | Micro Infarctions in Brainstem regardless of age | 1.1517 | 1.1093 | 1.1957 | 1.57E-13 | 5.50E-12 |
| CALM3 | astrocytes | Ast.1 | Micro Subacute Infarctions in Subcortex | 1.0639 | 1.0285 | 1.1005 | 0.0003297 | 0.0011541 |
| CALM3 | astrocytes | Ast.1 | Micro subacute infarctions regardless of location | 1.046 | 1.018 | 1.0748 | 0.001169 | 0.0037197 |
| CALM3 | astrocytes | Ast.1 | Subacute Infarctions in Cortex regardless of size | 0.9639 | 0.9372 | 0.9914 | 0.0103749 | 0.0259373 |
| CALM3 | astrocytes | Ast.2 | Acute Infarctions in Cortex regardless of size | 2.4557 | 1.4749 | 4.0887 | 0.0005524 | 0.0007686 |
| CALM3 | astrocytes | Ast.2 | Acute Infarctions regardless of size/location | 0.1554 | 0.0934 | 0.2585 | 7.48E-13 | 2.66E-12 |
| CALM3 | astrocytes | Ast.2 | Chronic Infarctions in Brainstem regardless of size | 2.9599 | 2.4045 | 3.6436 | 1.39E-24 | 1.11E-23 |
| CALM3 | astrocytes | Ast.2 | Chronic Infarctions in Subcortex regardless of size | 0.8735 | 0.7791 | 0.9793 | 0.0204652 | 0.0261954 |
| CALM3 | astrocytes | Ast.2 | Chronic infarctions regardless of size/location | 0.7888 | 0.7057 | 0.8817 | 2.96E-05 | 4.99E-05 |
| CALM3 | astrocytes | Ast.2 | Chronic microinfarcts (regardless of location) | 1.5636 | 1.3706 | 1.7839 | 2.96E-11 | 7.29E-11 |
| CALM3 | astrocytes | Ast.2 | Gross Acute Infarctions any location | 2.6347 | 1.5706 | 4.4197 | 0.0002419 | 0.0003687 |
| CALM3 | astrocytes | Ast.2 | Gross Acute Infarctions in Cortex | 2.6347 | 1.5706 | 4.4197 | 0.0002419 | 0.0003687 |
| CALM3 | astrocytes | Ast.2 | Gross Chronic Infarctions in Brainstem | 3.1219 | 2.5186 | 3.8697 | 2.73E-25 | 2.91E-24 |
| CALM3 | astrocytes | Ast.2 | Gross Infarctions in Brainstem regardless of age | 3.1574 | 2.548 | 3.9125 | 7.86E-26 | 1.26E-24 |
| CALM3 | astrocytes | Ast.2 | Gross Infarctions in Cortex regardless of age | 1.5339 | 1.3431 | 1.7518 | 2.74E-10 | 5.85E-10 |
| CALM3 | astrocytes | Ast.2 | Gross Subacute Infarctions any location | 1.5489 | 1.3672 | 1.7548 | 6.26E-12 | 1.82E-11 |
| CALM3 | astrocytes | Ast.2 | Gross Subacute Infarctions in Subcortex | 1.3715 | 1.2059 | 1.5598 | 1.49E-06 | 2.65E-06 |

| | | | | | | | | |
|---|---|---|---|---|---|---|---|---|
| CALM3 | astrocytes | Ast.2 | Gross chronic infarctions in subcortex | 0.6343 | 0.5575 | 0.7218 | 5.02E-12 | 1.61E-11 |
| CALM3 | astrocytes | Ast.2 | Gross chronic infarctions regardless of location | 0.6152 | 0.5466 | 0.6923 | 7.40E-16 | 2.96E-15 |
| CALM3 | astrocytes | Ast.2 | Gross infarctions in subcortex regardless of age | 0.6602 | 0.5856 | 0.7442 | 1.12E-11 | 2.99E-11 |
| CALM3 | astrocytes | Ast.2 | Gross subacute infarctions in cortex | 2.3534 | 1.9648 | 2.8188 | 1.47E-20 | 6.72E-20 |
| CALM3 | astrocytes | Ast.2 | Infarctions in Brainstem regardless of size/age | 3.0532 | 2.4863 | 3.7494 | 1.72E-26 | 5.50E-25 |
| CALM3 | astrocytes | Ast.2 | Infarctions in Cortex regardless of size/age | 1.4087 | 1.2471 | 1.5914 | 3.57E-08 | 7.14E-08 |
| CALM3 | astrocytes | Ast.2 | Infarctions in Subcortex regardless of size/age | 0.6766 | 0.6028 | 0.7595 | 3.51E-11 | 8.02E-11 |
| CALM3 | astrocytes | Ast.2 | Micro Chronic Infarctions in Subcortex | 2.1494 | 1.8409 | 2.5097 | 3.70E-22 | 1.97E-21 |
| CALM3 | astrocytes | Ast.2 | Micro Infarctions in Brainstem regardless of age | 2.0339 | 1.0482 | 3.9465 | 0.0357883 | 0.0440471 |
| CALM3 | astrocytes | Ast.2 | Micro Infarctions in Subcortex regardless of age | 1.223 | 1.0682 | 1.4003 | 0.0035534 | 0.0047378 |
| CALM3 | astrocytes | Ast.2 | Subacute Infarctions in Cortex regardless of size | 2.2936 | 1.9391 | 2.7129 | 3.31E-22 | 1.97E-21 |
| CALM3 | astrocytes | Ast.2 | Subacute Infarctions in Subcortex regardless of size | 1.2334 | 1.0951 | 1.3892 | 0.0005449 | 0.0007686 |
| CALM3 | astrocytes | Ast.2 | Subacute Infarctions regardless of size/location | 1.3561 | 1.2072 | 1.5234 | 2.85E-07 | 5.36E-07 |
| CALM3 | astrocytes | Ast.3 | Acute Infarctions in Subcortex regardless of size | 1.0485 | 1.0103 | 1.0882 | 0.0124653 | 0.0338345 |
| CALM3 | astrocytes | Ast.3 | Acute Infarctions regardless of size/location | 1.0329 | 1.0085 | 1.0579 | 0.007861 | 0.0229783 |
| CALM3 | astrocytes | Ast.3 | Chronic Infarctions in Cortex regardless of size | 0.9651 | 0.9505 | 0.9798 | 4.45E-06 | 5.64E-05 |
| CALM3 | astrocytes | Ast.3 | Gross Chronic Infarctions in Brainstem | 0.9451 | 0.9133 | 0.978 | 0.0012312 | 0.0058482 |
| CALM3 | astrocytes | Ast.3 | Gross Subacute Infarctions in Subcortex | 0.9634 | 0.9382 | 0.9893 | 0.0058466 | 0.0185142 |
| CALM3 | astrocytes | Ast.3 | Infarctions in Cortex regardless of size/age | 0.978 | 0.9643 | 0.9919 | 0.0019588 | 0.0074765 |
| CALM3 | astrocytes | Ast.3 | Micro Acute Infarctions in Cortex | 1.0831 | 1.0297 | 1.1393 | 0.0019675 | 0.0074765 |
| CALM3 | astrocytes | Ast.3 | Micro Acute Infarctions regardless of location | 1.0667 | 1.0259 | 1.1092 | 0.001184 | 0.0058482 |
| CALM3 | astrocytes | Ast.3 | Micro Chronic Infarctions in Cortex | 0.9783 | 0.9605 | 0.9965 | 0.0195266 | 0.0494675 |
| CALM3 | astrocytes | Ast.3 | Micro Infarctions in Brainstem regardless of age | 1.1128 | 1.0778 | 1.1489 | 5.44E-11 | 2.07E-09 |
| CALM3 | astrocytes | Ast.3 | Micro Subacute Infarctions in Subcortex | 1.0674 | 1.0375 | 1.0981 | 6.83E-06 | 6.49E-05 |
| CALM3 | astrocytes | Ast.3 | Micro subacute infarctions in cortex | 0.9045 | 0.8667 | 0.944 | 4.07E-06 | 5.64E-05 |
| CALM3 | astrocytes | Ast.3 | Micro subacute infarctions regardless of age | 0.9761 | 0.9597 | 0.9929 | 0.0055002 | 0.0185142 |
| CALM3 | astrocytes | Ast.3 | Subacute Infarctions in Brainstem regardless of size | 1.0733 | 1.0341 | 1.1141 | 0.0001989 | 0.0015115 |
| CALM3 | astrocytes | Ast.3 | Subacute Infarctions in Cortex regardless of size | 0.9577 | 0.9354 | 0.9806 | 0.0003337 | 0.0021132 |
| CALM3 | astrocytes | Ast.4 | Acute Infarctions in Cortex regardless of size | 1.049 | 1.0044 | 1.0956 | 0.0310414 | 0.0471829 |
| CALM3 | astrocytes | Ast.4 | Acute Infarctions regardless of size/location | 1.0446 | 1.0067 | 1.0838 | 0.0204926 | 0.0338574 |
| CALM3 | astrocytes | Ast.4 | Chronic Infarctions in Brainstem regardless of size | 1.1239 | 1.0846 | 1.1646 | 1.23E-10 | 5.84E-10 |
| CALM3 | astrocytes | Ast.4 | Chronic Infarctions in Subcortex regardless of size | 0.9753 | 0.9565 | 0.9945 | 0.0116996 | 0.0220701 |
| CALM3 | astrocytes | Ast.4 | Chronic infarctions regardless of size/location | 0.9335 | 0.916 | 0.9514 | 1.16E-12 | 8.82E-12 |
| CALM3 | astrocytes | Ast.4 | Chronic microinfarcts (regardless of location) | 1.0274 | 1.0059 | 1.0493 | 0.0121966 | 0.0220701 |

| | | | | | | | | |
|---|---|---|---|---|---|---|---|---|
| CALM3 | astrocytes | Ast.4 | Gross Chronic Infarctions in Brainstem | 1.0739 | 1.0297 | 1.12 | 0.0008807 | 0.0019687 |
| CALM3 | astrocytes | Ast.4 | Gross Infarctions in Brainstem regardless of age | 1.0716 | 1.0308 | 1.114 | 0.0004822 | 0.0012215 |
| CALM3 | astrocytes | Ast.4 | Gross Subacute Infarctions any location | 0.8976 | 0.8709 | 0.925 | 2.15E-12 | 1.36E-11 |
| CALM3 | astrocytes | Ast.4 | Gross Subacute Infarctions in Subcortex | 0.8137 | 0.7827 | 0.8459 | 2.59E-25 | 9.84E-24 |
| CALM3 | astrocytes | Ast.4 | Gross chronic infarctions in subcortex | 0.9756 | 0.9558 | 0.9959 | 0.0188305 | 0.0325254 |
| CALM3 | astrocytes | Ast.4 | Gross chronic infarctions regardless of location | 0.9369 | 0.9187 | 0.9554 | 6.92E-11 | 3.76E-10 |
| CALM3 | astrocytes | Ast.4 | Gross infarctions in subcortex regardless of age | 0.9437 | 0.9253 | 0.9624 | 7.86E-09 | 3.32E-08 |
| CALM3 | astrocytes | Ast.4 | Gross subacute infarctions in cortex | 0.9547 | 0.9157 | 0.9954 | 0.0294317 | 0.0466001 |
| CALM3 | astrocytes | Ast.4 | Infarctions in Brainstem regardless of size/age | 1.1307 | 1.0959 | 1.1665 | 1.30E-14 | 1.24E-13 |
| CALM3 | astrocytes | Ast.4 | Infarctions in Subcortex regardless of size/age | 0.9539 | 0.9361 | 0.972 | 9.24E-07 | 3.19E-06 |
| CALM3 | astrocytes | Ast.4 | Micro Acute Infarctions in Cortex | 1.132 | 1.0568 | 1.2127 | 0.0004115 | 0.001117 |
| CALM3 | astrocytes | Ast.4 | Micro Acute Infarctions regardless of location | 1.0781 | 1.0256 | 1.1333 | 0.0031598 | 0.0063197 |
| CALM3 | astrocytes | Ast.4 | Micro Chronic Infarctions in Subcortex | 1.042 | 1.0158 | 1.0688 | 0.0015066 | 0.0031805 |
| CALM3 | astrocytes | Ast.4 | Micro Infarctions in Brainstem regardless of age | 1.2264 | 1.1699 | 1.2857 | 2.31E-17 | 2.93E-16 |
| CALM3 | astrocytes | Ast.4 | Micro Infarctions in Subcortex regardless of age | 1.0397 | 1.0165 | 1.0635 | 0.0007183 | 0.001706 |
| CALM3 | astrocytes | Ast.4 | Micro subacute infarctions regardless of location | 1.0608 | 1.0269 | 1.0957 | 0.0003682 | 0.0010762 |
| CALM3 | astrocytes | Ast.4 | Subacute Infarctions in Brainstem regardless of size | 1.1445 | 1.0806 | 1.2122 | 4.20E-06 | 1.33E-05 |
| CALM3 | astrocytes | Ast.4 | Subacute Infarctions in Subcortex regardless of size | 0.873 | 0.8469 | 0.8998 | 1.60E-18 | 3.04E-17 |
| CALM3 | astrocytes | Ast.4 | Subacute Infarctions regardless of size/location | 0.9355 | 0.9124 | 0.9591 | 1.64E-07 | 6.23E-07 |
| CALM3 | astrocytes | Ast.5 | Acute Infarctions in Cortex regardless of size | 0.8861 | 0.8447 | 0.9296 | 7.42E-07 | 2.67E-06 |
| CALM3 | astrocytes | Ast.5 | Acute Infarctions in Subcortex regardless of size | 1.0745 | 1.0164 | 1.136 | 0.011319 | 0.0169785 |
| CALM3 | astrocytes | Ast.5 | Acute Infarctions regardless of size/location | 0.9476 | 0.9108 | 0.9859 | 0.0077215 | 0.0126351 |
| CALM3 | astrocytes | Ast.5 | Chronic Infarctions in Brainstem regardless of size | 1.1303 | 1.0368 | 1.2323 | 0.0054533 | 0.0103326 |
| CALM3 | astrocytes | Ast.5 | Chronic Infarctions in Cortex regardless of size | 0.9571 | 0.9271 | 0.9881 | 0.0069286 | 0.0124716 |
| CALM3 | astrocytes | Ast.5 | Chronic Infarctions in Subcortex regardless of size | 0.9034 | 0.8781 | 0.9294 | 2.34E-12 | 1.20E-11 |
| CALM3 | astrocytes | Ast.5 | Chronic infarctions regardless of size/location | 0.92 | 0.8946 | 0.9461 | 5.39E-09 | 2.16E-08 |
| CALM3 | astrocytes | Ast.5 | Gross Acute Infarctions in Cortex | 0.8758 | 0.818 | 0.9377 | 0.0001394 | 0.0003585 |
| CALM3 | astrocytes | Ast.5 | Gross Chronic Infarctions in Brainstem | 1.1261 | 1.0274 | 1.2343 | 0.0111589 | 0.0169785 |
| CALM3 | astrocytes | Ast.5 | Gross Infarctions in Brainstem regardless of age | 1.0833 | 1.0146 | 1.1566 | 0.0167334 | 0.0231693 |
| CALM3 | astrocytes | Ast.5 | Gross Infarctions in Cortex regardless of age | 0.8939 | 0.8634 | 0.9256 | 2.59E-10 | 1.17E-09 |
| CALM3 | astrocytes | Ast.5 | Gross Subacute Infarctions any location | 0.9483 | 0.9074 | 0.991 | 0.0182803 | 0.0243737 |
| CALM3 | astrocytes | Ast.5 | Gross chronic infarctions in cortex | 0.9342 | 0.8965 | 0.9734 | 0.0011896 | 0.0026766 |
| CALM3 | astrocytes | Ast.5 | Gross chronic infarctions in subcortex | 0.7787 | 0.7543 | 0.8039 | 1.10E-53 | 3.96E-52 |
| CALM3 | astrocytes | Ast.5 | Gross chronic infarctions regardless of location | 0.8103 | 0.7862 | 0.8351 | 1.26E-42 | 2.27E-41 |

| | | | | | | | | |
|---|---|---|---|---|---|---|---|---|
| CALM3 | astrocytes | Ast.5 | Gross infarctions in subcortex regardless of age | 0.838 | 0.8136 | 0.8631 | 9.16E-32 | 1.10E-30 |
| CALM3 | astrocytes | Ast.5 | Gross subacute infarctions in cortex | 0.9002 | 0.8492 | 0.9542 | 0.0004085 | 0.0009803 |
| CALM3 | astrocytes | Ast.5 | Infarctions in Brainstem regardless of size/age | 1.1023 | 1.0371 | 1.1716 | 0.00173 | 0.0036636 |
| CALM3 | astrocytes | Ast.5 | Infarctions in Cortex regardless of size/age | 0.9688 | 0.9404 | 0.9981 | 0.037001 | 0.0475727 |
| CALM3 | astrocytes | Ast.5 | Micro Acute Infarctions in Cortex | 0.9237 | 0.8734 | 0.9769 | 0.0054303 | 0.0103326 |
| CALM3 | astrocytes | Ast.5 | Micro Acute Infarctions regardless of location | 0.9329 | 0.8832 | 0.9853 | 0.0128082 | 0.0184439 |
| CALM3 | astrocytes | Ast.5 | Micro Chronic Infarctions in Cortex | 1.0775 | 1.037 | 1.1196 | 0.0001349 | 0.0003585 |
| CALM3 | astrocytes | Ast.5 | Micro Chronic Infarctions in Subcortex | 1.084 | 1.0488 | 1.1204 | 1.69E-06 | 5.53E-06 |
| CALM3 | astrocytes | Ast.5 | Micro Infarctions in Subcortex regardless of age | 1.1419 | 1.1093 | 1.1755 | 2.64E-19 | 1.90E-18 |
| CALM3 | astrocytes | Ast.5 | Micro Subacute Infarctions in Subcortex | 1.1862 | 1.1421 | 1.2321 | 1.04E-18 | 6.24E-18 |
| CALM3 | astrocytes | Ast.5 | Micro subacute infarctions regardless of age | 1.0457 | 1.0119 | 1.0806 | 0.0076914 | 0.0126351 |
| CALM3 | astrocytes | Ast.5 | Micro subacute infarctions regardless of location | 1.1964 | 1.1528 | 1.2417 | 2.85E-21 | 2.57E-20 |
| CALM3 | astrocytes | Ast.5 | Subacute Infarctions in Subcortex regardless of size | 1.0788 | 1.0395 | 1.1196 | 6.24E-05 | 0.0001872 |
| CALM3 | astrocytes | Ast.6 | Acute Infarctions in Cortex regardless of size | 0.8709 | 0.811 | 0.9353 | 0.000144 | 0.000768 |
| CALM3 | astrocytes | Ast.6 | Acute Infarctions in Subcortex regardless of size | 0.7995 | 0.7249 | 0.8818 | 7.64E-06 | 4.89E-05 |
| CALM3 | astrocytes | Ast.6 | Acute Infarctions regardless of size/location | 0.8507 | 0.7975 | 0.9075 | 9.27E-07 | 9.89E-06 |
| CALM3 | astrocytes | Ast.6 | Chronic microinfarcts (regardless of location) | 0.9021 | 0.8469 | 0.961 | 0.0014014 | 0.0056057 |
| CALM3 | astrocytes | Ast.6 | Gross Acute Infarctions any location | 0.9058 | 0.8314 | 0.9868 | 0.0236545 | 0.0497567 |
| CALM3 | astrocytes | Ast.6 | Gross Acute Infarctions in Cortex | 0.9058 | 0.8309 | 0.9876 | 0.0248783 | 0.0497567 |
| CALM3 | astrocytes | Ast.6 | Gross Infarctions in Brainstem regardless of age | 1.1394 | 1.0244 | 1.2673 | 0.0161757 | 0.04133 |
| CALM3 | astrocytes | Ast.6 | Gross Infarctions in Cortex regardless of age | 0.9343 | 0.8821 | 0.9896 | 0.0206243 | 0.0471412 |
| CALM3 | astrocytes | Ast.6 | Gross chronic infarctions in subcortex | 1.1755 | 1.1051 | 1.2503 | 2.82E-07 | 4.51E-06 |
| CALM3 | astrocytes | Ast.6 | Gross chronic infarctions regardless of location | 1.0693 | 1.0129 | 1.1289 | 0.0153119 | 0.04133 |
| CALM3 | astrocytes | Ast.6 | Gross infarctions in subcortex regardless of age | 1.1171 | 1.0524 | 1.1857 | 0.0002745 | 0.0012549 |
| CALM3 | astrocytes | Ast.6 | Infarctions in Brainstem regardless of size/age | 1.1323 | 1.0227 | 1.2536 | 0.0167903 | 0.04133 |
| CALM3 | astrocytes | Ast.6 | Infarctions in Cortex regardless of size/age | 0.926 | 0.8785 | 0.976 | 0.0041901 | 0.0134084 |
| CALM3 | astrocytes | Ast.6 | Infarctions in Subcortex regardless of size/age | 0.8888 | 0.8448 | 0.935 | 5.17E-06 | 4.14E-05 |
| CALM3 | astrocytes | Ast.6 | Micro Chronic Infarctions in Subcortex | 0.8799 | 0.8088 | 0.9573 | 0.0029425 | 0.0104621 |
| CALM3 | astrocytes | Ast.6 | Micro Infarctions in Subcortex regardless of age | 0.8079 | 0.7608 | 0.858 | 3.64E-12 | 1.16E-10 |
| CALM3 | astrocytes | Ast.7 | Chronic Infarctions in Subcortex regardless of size | 0.7852 | 0.7015 | 0.879 | 2.67E-05 | 0.0001639 |
| CALM3 | astrocytes | Ast.7 | Chronic infarctions regardless of size/location | 0.7955 | 0.7117 | 0.8891 | 5.56E-05 | 0.0001761 |
| CALM3 | astrocytes | Ast.7 | Gross chronic infarctions in subcortex | 0.7751 | 0.6912 | 0.8693 | 1.33E-05 | 0.0001639 |
| CALM3 | astrocytes | Ast.7 | Gross chronic infarctions regardless of location | 0.7902 | 0.7057 | 0.8848 | 4.49E-05 | 0.0001706 |
| CALM3 | astrocytes | Ast.7 | Gross infarctions in subcortex regardless of age | 0.7875 | 0.7033 | 0.8818 | 3.45E-05 | 0.0001639 |

| | | | | | | | | |
|---|---|---|---|---|---|---|---|---|
| CALM3 | astrocytes | Ast.7 | Infarctions in Subcortex regardless of size/age | 0.7893 | 0.706 | 0.8825 | 3.27E-05 | 0.0001639 |
| CALM3 | astrocytes | Ast.8 | Chronic Infarctions in Cortex regardless of size | 1.3546 | 1.1646 | 1.5757 | 8.30E-05 | 0.0002652 |
| CALM3 | astrocytes | Ast.8 | Chronic microinfarcts (regardless of location) | 1.3538 | 1.1636 | 1.5752 | 8.84E-05 | 0.0002652 |
| CALM3 | astrocytes | Ast.8 | Gross Infarctions in Cortex regardless of age | 1.4866 | 1.1928 | 1.8527 | 0.0004169 | 0.0010006 |
| CALM3 | astrocytes | Ast.8 | Gross chronic infarctions in subcortex | 0.7219 | 0.5762 | 0.9044 | 0.0046059 | 0.0092118 |
| CALM3 | astrocytes | Ast.8 | Gross chronic infarctions regardless of location | 0.7749 | 0.6198 | 0.9687 | 0.0251566 | 0.0377349 |
| CALM3 | astrocytes | Ast.8 | Infarctions in Cortex regardless of size/age | 1.4723 | 1.2695 | 1.7077 | 3.15E-07 | 3.44E-06 |
| CALM3 | astrocytes | Ast.8 | Micro Infarctions in Subcortex regardless of age | 1.3184 | 1.0591 | 1.6413 | 0.0133693 | 0.0229187 |
| CALM3 | astrocytes | Ast.8 | Micro subacute infarctions regardless of age | 1.4632 | 1.2604 | 1.6986 | 5.74E-07 | 3.44E-06 |
| CALM3 | astrocytes | Ast.9 | Chronic Infarctions in Cortex regardless of size | 1.1035 | 1.0207 | 1.1931 | 0.0132967 | 0.0166209 |
| CALM3 | astrocytes | Ast.9 | Chronic Infarctions in Subcortex regardless of size | 1.2743 | 1.1959 | 1.3578 | 7.24E-14 | 3.62E-13 |
| CALM3 | astrocytes | Ast.9 | Chronic infarctions regardless of size/location | 1.1427 | 1.0763 | 1.2133 | 1.28E-05 | 1.92E-05 |
| CALM3 | astrocytes | Ast.9 | Gross Infarctions in Cortex regardless of age | 1.2315 | 1.1475 | 1.3216 | 7.60E-09 | 1.63E-08 |
| CALM3 | astrocytes | Ast.9 | Gross chronic infarctions in cortex | 1.3962 | 1.2579 | 1.5498 | 3.63E-10 | 9.08E-10 |
| CALM3 | astrocytes | Ast.9 | Gross chronic infarctions in subcortex | 1.2585 | 1.1784 | 1.3441 | 7.44E-12 | 2.79E-11 |
| CALM3 | astrocytes | Ast.9 | Gross chronic infarctions regardless of location | 1.2513 | 1.1721 | 1.3358 | 1.81E-11 | 5.43E-11 |
| CALM3 | astrocytes | Ast.9 | Gross infarctions in subcortex regardless of age | 1.2912 | 1.2099 | 1.3781 | 1.39E-14 | 1.04E-13 |
| CALM3 | astrocytes | Ast.9 | Infarctions in Cortex regardless of size/age | 1.1279 | 1.0568 | 1.2037 | 0.0002908 | 0.0003965 |
| CALM3 | astrocytes | Ast.9 | Infarctions in Subcortex regardless of size/age | 1.2897 | 1.2105 | 1.3739 | 3.39E-15 | 5.09E-14 |
| CALM3 | astrocytes | Ast.9 | Micro Infarctions in Subcortex regardless of age | 1.1543 | 1.0824 | 1.2311 | 1.24E-05 | 1.92E-05 |
| CALM3 | astrocytes | Ast.9 | Subacute Infarctions regardless of size/location | 1.2881 | 1.172 | 1.4157 | 1.50E-07 | 2.81E-07 |
| CALM3 | astrocytes | Ast.10 | Chronic Infarctions in Cortex regardless of size | 1.0939 | 1.0408 | 1.1497 | 0.0004043 | 0.0013139 |
| CALM3 | astrocytes | Ast.10 | Chronic Infarctions in Subcortex regardless of size | 1.1233 | 1.0695 | 1.1798 | 3.43E-06 | 2.97E-05 |
| CALM3 | astrocytes | Ast.10 | Chronic infarctions regardless of size/location | 1.0752 | 1.024 | 1.1289 | 0.0035542 | 0.009241 |
| CALM3 | astrocytes | Ast.10 | Chronic microinfarcts (regardless of location) | 1.098 | 1.0435 | 1.1554 | 0.0003182 | 0.0011818 |
| CALM3 | astrocytes | Ast.10 | Gross chronic infarctions in subcortex | 1.1194 | 1.0662 | 1.1752 | 5.51E-06 | 3.58E-05 |
| CALM3 | astrocytes | Ast.10 | Gross infarctions in subcortex regardless of age | 1.1367 | 1.0821 | 1.194 | 3.33E-07 | 4.33E-06 |
| CALM3 | astrocytes | Ast.10 | Infarctions in Cortex regardless of size/age | 1.0988 | 1.0456 | 1.1547 | 0.0001991 | 0.0010354 |
| CALM3 | astrocytes | Ast.10 | Infarctions in Subcortex regardless of size/age | 1.1443 | 1.0879 | 1.2037 | 1.76E-07 | 4.33E-06 |
| CALM3 | astrocytes | Ast.10 | Micro Chronic Infarctions in Cortex | 1.1034 | 1.046 | 1.164 | 0.0003082 | 0.0011818 |
| CALM3 | astrocytes | Ast.10 | Micro subacute infarctions regardless of age | 1.0928 | 1.0361 | 1.1527 | 0.0011029 | 0.0031861 |
| CALM3 | oligodendrocytes | Oli.1 | Chronic Infarctions in Cortex regardless of size | 0.9096 | 0.8574 | 0.965 | 0.0016951 | 0.0101708 |
| CALM3 | oligodendrocytes | Oli.1 | Chronic infarctions regardless of size/location | 0.9029 | 0.8584 | 0.9496 | 7.25E-05 | 0.00261 |
| CALM3 | oligodendrocytes | Oli.1 | Gross chronic infarctions regardless of location | 0.9097 | 0.8628 | 0.9591 | 0.0004495 | 0.0039462 |

| | | | | | | | | |
|---|---|---|---|---|---|---|---|---|
| CALM3 | oligodendrocytes | Oli.1 | Infarctions in Brainstem regardless of size/age | 1.133 | 1.033 | 1.2427 | 0.0080561 | 0.0414313 |
| CALM3 | oligodendrocytes | Oli.1 | Infarctions in Cortex regardless of size/age | 0.9067 | 0.8577 | 0.9585 | 0.0005481 | 0.0039462 |
| CALM3 | oligodendrocytes | Oli.1 | Micro Infarctions in Brainstem regardless of age | 1.2776 | 1.1193 | 1.4584 | 0.0002844 | 0.0034122 |
| CALM3 | oligodendrocytes | Oli.1 | Subacute Infarctions in Brainstem regardless of size | 1.3419 | 1.1471 | 1.5699 | 0.0002387 | 0.0034122 |
| CALM3 | oligodendrocytes | Oli.2 | Chronic Infarctions in Brainstem regardless of size | 1.0885 | 1.0467 | 1.132 | 2.17E-05 | 0.0004123 |
| CALM3 | oligodendrocytes | Oli.2 | Chronic microinfarcts (regardless of location) | 1.0426 | 1.0203 | 1.0653 | 0.0001553 | 0.0014756 |
| CALM3 | oligodendrocytes | Oli.2 | Gross Chronic Infarctions in Brainstem | 1.0665 | 1.0173 | 1.1181 | 0.0075788 | 0.0306906 |
| CALM3 | oligodendrocytes | Oli.2 | Gross Subacute Infarctions in Subcortex | 0.9294 | 0.8896 | 0.971 | 0.0010546 | 0.0050095 |
| CALM3 | oligodendrocytes | Oli.2 | Infarctions in Brainstem regardless of size/age | 1.0677 | 1.0331 | 1.1036 | 9.89E-05 | 0.0012527 |
| CALM3 | oligodendrocytes | Oli.2 | Micro Chronic Infarctions in Cortex | 1.0463 | 1.0186 | 1.0746 | 0.000925 | 0.0050095 |
| CALM3 | oligodendrocytes | Oli.2 | Micro Chronic Infarctions in Subcortex | 1.0434 | 1.0174 | 1.0702 | 0.0009899 | 0.0050095 |
| CALM3 | oligodendrocytes | Oli.2 | Micro Infarctions in Brainstem regardless of age | 1.1172 | 1.0615 | 1.1757 | 2.14E-05 | 0.0004123 |
| CALM3 | oligodendrocytes | Oli.2 | Micro Infarctions in Subcortex regardless of age | 1.0394 | 1.0161 | 1.0633 | 0.0008599 | 0.0050095 |
| CALM3 | oligodendrocytes | Oli.2 | Subacute Infarctions in Subcortex regardless of size | 0.9593 | 0.9302 | 0.9892 | 0.0080765 | 0.0306906 |
| CALM3 | oligodendrocytes | Oli.3 | Acute Infarctions in Cortex regardless of size | 1.1499 | 1.033 | 1.28 | 0.0106627 | 0.044656 |
| CALM3 | oligodendrocytes | Oli.3 | Chronic infarctions regardless of size/location | 0.9319 | 0.8859 | 0.9802 | 0.0062635 | 0.0322124 |
| CALM3 | oligodendrocytes | Oli.3 | Gross Infarctions in Cortex regardless of age | 1.1015 | 1.0386 | 1.1682 | 0.0012786 | 0.0138725 |
| CALM3 | oligodendrocytes | Oli.3 | Gross Subacute Infarctions in Subcortex | 0.7553 | 0.6728 | 0.848 | 1.99E-06 | 7.16E-05 |
| CALM3 | oligodendrocytes | Oli.3 | Gross chronic infarctions regardless of location | 0.9348 | 0.8873 | 0.9848 | 0.011164 | 0.044656 |
| CALM3 | oligodendrocytes | Oli.3 | Micro Chronic Infarctions in Subcortex | 1.1136 | 1.046 | 1.1855 | 0.0007555 | 0.0135997 |
| CALM3 | oligodendrocytes | Oli.3 | Micro Infarctions in Brainstem regardless of age | 1.2019 | 1.0677 | 1.3528 | 0.0023238 | 0.0167316 |
| CALM3 | oligodendrocytes | Oli.3 | Micro Infarctions in Subcortex regardless of age | 1.0976 | 1.0361 | 1.1628 | 0.0015414 | 0.0138725 |
| CALM3 | oligodendrocytes | Oli.3 | Subacute Infarctions in Subcortex regardless of size | 0.8912 | 0.8237 | 0.9642 | 0.0041228 | 0.0247369 |
| CALM3 | oligodendrocytes | Oli.4 | Acute Infarctions in Cortex regardless of size | 1.3363 | 1.135 | 1.5733 | 0.0005015 | 0.0008637 |
| CALM3 | oligodendrocytes | Oli.4 | Acute Infarctions regardless of size/location | 1.3577 | 1.1629 | 1.5852 | 0.0001091 | 0.0002115 |
| CALM3 | oligodendrocytes | Oli.4 | Chronic Infarctions in Brainstem regardless of size | 1.8943 | 1.5477 | 2.3186 | 5.81E-10 | 2.25E-09 |
| CALM3 | oligodendrocytes | Oli.4 | Chronic Infarctions in Subcortex regardless of size | 0.8352 | 0.7694 | 0.9065 | 1.67E-05 | 3.45E-05 |
| CALM3 | oligodendrocytes | Oli.4 | Chronic infarctions regardless of size/location | 0.7948 | 0.7322 | 0.8627 | 4.08E-08 | 1.15E-07 |
| CALM3 | oligodendrocytes | Oli.4 | Chronic microinfarcts (regardless of location) | 0.873 | 0.799 | 0.9538 | 0.0026413 | 0.0038991 |
| CALM3 | oligodendrocytes | Oli.4 | Gross Acute Infarctions any location | 1.3507 | 1.1468 | 1.5909 | 0.0003178 | 0.0005795 |
| CALM3 | oligodendrocytes | Oli.4 | Gross Acute Infarctions in Cortex | 1.3395 | 1.132 | 1.5851 | 0.0006661 | 0.0010324 |
| CALM3 | oligodendrocytes | Oli.4 | Gross Chronic Infarctions in Brainstem | 1.7783 | 1.4215 | 2.2246 | 4.71E-07 | 1.04E-06 |
| CALM3 | oligodendrocytes | Oli.4 | Gross Infarctions in Brainstem regardless of age | 1.9005 | 1.5525 | 2.3264 | 4.86E-10 | 2.15E-09 |
| CALM3 | oligodendrocytes | Oli.4 | Gross Subacute Infarctions any location | 0.7111 | 0.63 | 0.8025 | 3.33E-08 | 1.03E-07 |

| | | | | | | | | |
|---|---|---|---|---|---|---|---|---|
| CALM3 | oligodendrocytes | Oli.4 | Gross Subacute Infarctions in Subcortex | 0.658 | 0.5787 | 0.7483 | 1.75E-10 | 9.04E-10 |
| CALM3 | oligodendrocytes | Oli.4 | Gross chronic infarctions in cortex | 0.8426 | 0.7459 | 0.9519 | 0.0059204 | 0.0079797 |
| CALM3 | oligodendrocytes | Oli.4 | Gross chronic infarctions in subcortex | 0.8623 | 0.7924 | 0.9385 | 0.000605 | 0.0009871 |
| CALM3 | oligodendrocytes | Oli.4 | Gross chronic infarctions regardless of location | 0.8059 | 0.7422 | 0.8751 | 2.80E-07 | 6.68E-07 |
| CALM3 | oligodendrocytes | Oli.4 | Gross infarctions in subcortex regardless of age | 0.7588 | 0.6981 | 0.8248 | 8.80E-11 | 5.46E-10 |
| CALM3 | oligodendrocytes | Oli.4 | Gross subacute infarctions in cortex | 0.6828 | 0.5315 | 0.8772 | 0.0028344 | 0.0039939 |
| CALM3 | oligodendrocytes | Oli.4 | Infarctions in Brainstem regardless of size/age | 2.0281 | 1.6901 | 2.4337 | 2.93E-14 | 9.08E-13 |
| CALM3 | oligodendrocytes | Oli.4 | Infarctions in Subcortex regardless of size/age | 0.7391 | 0.6801 | 0.8034 | 1.16E-12 | 1.80E-11 |
| CALM3 | oligodendrocytes | Oli.4 | Micro Chronic Infarctions in Subcortex | 0.6803 | 0.5946 | 0.7784 | 2.08E-08 | 7.16E-08 |
| CALM3 | oligodendrocytes | Oli.4 | Micro Infarctions in Subcortex regardless of age | 0.7564 | 0.6817 | 0.8393 | 1.43E-07 | 3.69E-07 |
| CALM3 | oligodendrocytes | Oli.4 | Micro Subacute Infarctions in Subcortex | 0.835 | 0.7211 | 0.967 | 0.0160268 | 0.0198732 |
| CALM3 | oligodendrocytes | Oli.4 | Micro subacute infarctions regardless of age | 1.1631 | 1.0293 | 1.3141 | 0.0153396 | 0.0198136 |
| CALM3 | oligodendrocytes | Oli.4 | Micro subacute infarctions regardless of location | 0.8616 | 0.7474 | 0.9933 | 0.0400932 | 0.0478034 |
| CALM3 | oligodendrocytes | Oli.4 | Subacute Infarctions in Subcortex regardless of size | 0.6891 | 0.6213 | 0.7643 | 1.80E-12 | 1.86E-11 |
| CALM3 | oligodendrocytes | Oli.4 | Subacute Infarctions regardless of size/location | 0.715 | 0.6464 | 0.7909 | 7.19E-11 | 5.46E-10 |
| CALM3 | oligodendrocytes | Oli.8 | Acute Infarctions in Cortex regardless of size | 0.9508 | 0.9125 | 0.9906 | 0.0159661 | 0.0466702 |
| CALM3 | oligodendrocytes | Oli.8 | Chronic Infarctions in Brainstem regardless of size | 1.0809 | 1.034 | 1.1299 | 0.000589 | 0.0027976 |
| CALM3 | oligodendrocytes | Oli.8 | Chronic Infarctions in Cortex regardless of size | 0.9632 | 0.9407 | 0.9862 | 0.0018714 | 0.0071113 |
| CALM3 | oligodendrocytes | Oli.8 | Chronic infarctions regardless of size/location | 0.9621 | 0.9421 | 0.9824 | 0.0002977 | 0.0018852 |
| CALM3 | oligodendrocytes | Oli.8 | Chronic microinfarcts (regardless of location) | 0.9705 | 0.9476 | 0.994 | 0.0140242 | 0.0444099 |
| CALM3 | oligodendrocytes | Oli.8 | Infarctions in Brainstem regardless of size/age | 1.0923 | 1.0516 | 1.1346 | 5.24E-06 | 9.96E-05 |
| CALM3 | oligodendrocytes | Oli.8 | Infarctions in Cortex regardless of size/age | 0.9637 | 0.9427 | 0.9853 | 0.001058 | 0.0044672 |
| CALM3 | oligodendrocytes | Oli.8 | Micro Chronic Infarctions in Cortex | 0.9393 | 0.9125 | 0.9669 | 2.23E-05 | 0.0002119 |
| CALM3 | oligodendrocytes | Oli.8 | Micro Infarctions in Brainstem regardless of age | 1.1819 | 1.1211 | 1.2461 | 5.77E-10 | 2.19E-08 |
| CALM3 | oligodendrocytes | Oli.8 | Micro subacute infarctions regardless of age | 0.9506 | 0.9258 | 0.9759 | 0.0001634 | 0.0012415 |
| CALM3 | oligodendrocytes | Oli.8 | Micro subacute infarctions regardless of location | 1.056 | 1.02 | 1.0933 | 0.0020791 | 0.0071823 |
| CALM3 | oligodendrocytes | Oli.8 | Subacute Infarctions in Brainstem regardless of size | 1.1513 | 1.0801 | 1.2273 | 1.54E-05 | 0.0001951 |
| CALM3 | oligodendrocytes | Oli.8 | Subacute Infarctions regardless of size/location | 1.0498 | 1.022 | 1.0784 | 0.0003963 | 0.0021513 |
| CALM3 | oligodendrocytes | Oli.9 | Acute Infarctions in Cortex regardless of size | 1.1475 | 1.0469 | 1.2577 | 0.0032853 | 0.0191641 |
| CALM3 | oligodendrocytes | Oli.9 | Chronic infarctions regardless of size/location | 0.9495 | 0.9126 | 0.9879 | 0.0104274 | 0.0384472 |
| CALM3 | oligodendrocytes | Oli.9 | Gross Infarctions in Cortex regardless of age | 1.0811 | 1.0276 | 1.1374 | 0.0025908 | 0.0181359 |
| CALM3 | oligodendrocytes | Oli.9 | Gross Subacute Infarctions any location | 0.8774 | 0.8172 | 0.9419 | 0.0003042 | 0.0041019 |
| CALM3 | oligodendrocytes | Oli.9 | Gross Subacute Infarctions in Subcortex | 0.797 | 0.727 | 0.8737 | 1.31E-06 | 4.59E-05 |
| CALM3 | oligodendrocytes | Oli.9 | Gross chronic infarctions in cortex | 1.0883 | 1.027 | 1.1531 | 0.0042078 | 0.0210392 |

| | | | | | | | | |
|---|---|---|---|---|---|---|---|---|
| CALM3 | oligodendrocytes | Oli.9 | Infarctions in Subcortex regardless of size/age | 0.9497 | 0.9126 | 0.9882 | 0.0109849 | 0.0384472 |
| CALM3 | oligodendrocytes | Oli.9 | Micro Infarctions in Brainstem regardless of age | 1.16 | 1.0601 | 1.2693 | 0.0012332 | 0.0107902 |
| CALM3 | oligodendrocytes | Oli.9 | Subacute Infarctions in Subcortex regardless of size | 0.8911 | 0.8365 | 0.9493 | 0.0003516 | 0.0041019 |
| CALM3 | oligodendrocytes | Oli.9 | Subacute Infarctions regardless of size/location | 0.9304 | 0.8827 | 0.9806 | 0.0071733 | 0.0313831 |
| CALM3 | oligodendrocytes | Oli.10 | Acute Infarctions in Cortex regardless of size | 1.1053 | 1.0691 | 1.1427 | 3.81E-09 | 6.86E-09 |
| CALM3 | oligodendrocytes | Oli.10 | Acute Infarctions in Subcortex regardless of size | 1.0961 | 1.0542 | 1.1397 | 3.98E-06 | 5.69E-06 |
| CALM3 | oligodendrocytes | Oli.10 | Acute Infarctions regardless of size/location | 1.0995 | 1.0691 | 1.1308 | 3.44E-11 | 7.74E-11 |
| CALM3 | oligodendrocytes | Oli.10 | Chronic Infarctions in Brainstem regardless of size | 1.1511 | 1.1134 | 1.19 | 1.11E-16 | 3.63E-16 |
| CALM3 | oligodendrocytes | Oli.10 | Chronic Infarctions in Cortex regardless of size | 1.0487 | 1.0292 | 1.0687 | 7.23E-07 | 1.13E-06 |
| CALM3 | oligodendrocytes | Oli.10 | Chronic Infarctions in Subcortex regardless of size | 0.9729 | 0.9559 | 0.9902 | 0.00228 | 0.0029314 |
| CALM3 | oligodendrocytes | Oli.10 | Chronic infarctions regardless of size/location | 0.9415 | 0.9259 | 0.9573 | 1.46E-12 | 3.75E-12 |
| CALM3 | oligodendrocytes | Oli.10 | Chronic microinfarcts (regardless of location) | 1.0923 | 1.0716 | 1.1134 | 1.56E-19 | 7.02E-19 |
| CALM3 | oligodendrocytes | Oli.10 | Gross Acute Infarctions any location | 1.1348 | 1.0941 | 1.177 | 1.20E-11 | 2.88E-11 |
| CALM3 | oligodendrocytes | Oli.10 | Gross Acute Infarctions in Cortex | 1.1366 | 1.0923 | 1.1827 | 2.80E-10 | 5.60E-10 |
| CALM3 | oligodendrocytes | Oli.10 | Gross Infarctions in Brainstem regardless of age | 1.0925 | 1.0537 | 1.1326 | 1.58E-06 | 2.37E-06 |
| CALM3 | oligodendrocytes | Oli.10 | Gross Infarctions in Cortex regardless of age | 1.0749 | 1.0539 | 1.0963 | 7.21E-13 | 2.00E-12 |
| CALM3 | oligodendrocytes | Oli.10 | Gross Subacute Infarctions in Subcortex | 0.9048 | 0.8737 | 0.9371 | 2.28E-08 | 3.91E-08 |
| CALM3 | oligodendrocytes | Oli.10 | Gross chronic infarctions in cortex | 1.0664 | 1.0421 | 1.0914 | 4.82E-08 | 7.89E-08 |
| CALM3 | oligodendrocytes | Oli.10 | Gross chronic infarctions in subcortex | 0.9404 | 0.9228 | 0.9583 | 1.63E-10 | 3.45E-10 |
| CALM3 | oligodendrocytes | Oli.10 | Gross chronic infarctions regardless of location | 0.9212 | 0.9052 | 0.9374 | 2.82E-20 | 1.45E-19 |
| CALM3 | oligodendrocytes | Oli.10 | Gross infarctions in subcortex regardless of age | 0.9592 | 0.9424 | 0.9764 | 4.11E-06 | 5.69E-06 |
| CALM3 | oligodendrocytes | Oli.10 | Gross subacute infarctions in cortex | 1.0388 | 1.004 | 1.0747 | 0.0287083 | 0.0333387 |
| CALM3 | oligodendrocytes | Oli.10 | Infarctions in Brainstem regardless of size/age | 1.1965 | 1.1636 | 1.2302 | 1.33E-36 | 2.39E-35 |
| CALM3 | oligodendrocytes | Oli.10 | Infarctions in Cortex regardless of size/age | 1.0573 | 1.0388 | 1.0761 | 5.68E-10 | 1.08E-09 |
| CALM3 | oligodendrocytes | Oli.10 | Micro Acute Infarctions regardless of location | 1.0498 | 1.0094 | 1.0918 | 0.0153075 | 0.0190025 |
| CALM3 | oligodendrocytes | Oli.10 | Micro Chronic Infarctions in Cortex | 1.101 | 1.076 | 1.1267 | 2.58E-16 | 7.74E-16 |
| CALM3 | oligodendrocytes | Oli.10 | Micro Chronic Infarctions in Subcortex | 1.1269 | 1.1012 | 1.1532 | 2.99E-24 | 2.15E-23 |
| CALM3 | oligodendrocytes | Oli.10 | Micro Infarctions in Brainstem regardless of age | 1.3422 | 1.2916 | 1.3947 | 5.30E-51 | 1.91E-49 |
| CALM3 | oligodendrocytes | Oli.10 | Micro Infarctions in Subcortex regardless of age | 1.1203 | 1.0981 | 1.1429 | 9.36E-29 | 8.42E-28 |
| CALM3 | oligodendrocytes | Oli.10 | Micro Subacute Infarctions in Subcortex | 1.1598 | 1.121 | 1.2 | 1.47E-17 | 5.29E-17 |
| CALM3 | oligodendrocytes | Oli.10 | Micro subacute infarctions regardless of age | 1.0986 | 1.0755 | 1.1221 | 3.30E-18 | 1.32E-17 |
| CALM3 | oligodendrocytes | Oli.10 | Micro subacute infarctions regardless of location | 1.1392 | 1.1089 | 1.1704 | 3.03E-21 | 1.82E-20 |
| CALM3 | oligodendrocytes | Oli.10 | Subacute Infarctions in Brainstem regardless of size | 1.3104 | 1.2543 | 1.3691 | 1.12E-33 | 1.34E-32 |
| CALM3 | oligodendrocytes | Oli.10 | Subacute Infarctions in Cortex regardless of size | 1.033 | 1.0039 | 1.063 | 0.0261446 | 0.0313735 |

| | | | | | | | | |
|---|---|---|---|---|---|---|---|---|
| CALM3 | oligodendrocytes | Oli.10 | Subacute Infarctions regardless of size/location | 1.0465 | 1.0247 | 1.0688 | 2.38E-05 | 3.17E-05 |
| CALM3 | oligodendrocytes | Oli.11 | Acute Infarctions in Cortex regardless of size | 1.067 | 1.0282 | 1.1073 | 0.0006095 | 0.0033087 |
| CALM3 | oligodendrocytes | Oli.11 | Acute Infarctions regardless of size/location | 1.038 | 1.0076 | 1.0693 | 0.013957 | 0.0378834 |
| CALM3 | oligodendrocytes | Oli.11 | Gross Acute Infarctions any location | 1.0585 | 1.0199 | 1.0985 | 0.0026922 | 0.0102304 |
| CALM3 | oligodendrocytes | Oli.11 | Gross Acute Infarctions in Cortex | 1.0618 | 1.0174 | 1.1081 | 0.0059202 | 0.0187472 |
| CALM3 | oligodendrocytes | Oli.11 | Gross Chronic Infarctions in Brainstem | 0.9194 | 0.8871 | 0.9529 | 4.17E-06 | 3.96E-05 |
| CALM3 | oligodendrocytes | Oli.11 | Gross Infarctions in Brainstem regardless of age | 0.9281 | 0.8991 | 0.958 | 4.07E-06 | 3.96E-05 |
| CALM3 | oligodendrocytes | Oli.11 | Gross Infarctions in Cortex regardless of age | 1.0393 | 1.0202 | 1.0588 | 4.62E-05 | 0.0003511 |
| CALM3 | oligodendrocytes | Oli.11 | Gross chronic infarctions in cortex | 1.0327 | 1.0115 | 1.0544 | 0.0023803 | 0.0100502 |
| CALM3 | oligodendrocytes | Oli.11 | Micro Infarctions in Brainstem regardless of age | 1.0723 | 1.0313 | 1.1151 | 0.0004582 | 0.0029021 |
| CALM3 | oligodendrocytes | Oli.11 | Micro Infarctions in Subcortex regardless of age | 1.0242 | 1.0065 | 1.0421 | 0.0069885 | 0.020428 |
| CALM3 | oligodendrocytes | Oli.11 | Micro Subacute Infarctions in Subcortex | 1.0679 | 1.0409 | 1.0956 | 4.78E-07 | 9.08E-06 |
| CALM3 | oligodendrocytes | Oli.11 | Micro subacute infarctions regardless of location | 1.0603 | 1.0368 | 1.0844 | 3.16E-07 | 9.08E-06 |
| CALM3 | oligodendrocytes | Oli.11 | Subacute Infarctions in Subcortex regardless of size | 1.0323 | 1.0098 | 1.0554 | 0.0048044 | 0.0165969 |
| CALM3 | oligodendrocytes | Oli.11 | Subacute Infarctions regardless of size/location | 1.0304 | 1.0109 | 1.0503 | 0.0021248 | 0.0100502 |
| CALM3 | oligodendrocytes | Oli.12 | Chronic Infarctions in Brainstem regardless of size | 1.1362 | 1.0904 | 1.1839 | 1.18E-09 | 2.12E-08 |
| CALM3 | oligodendrocytes | Oli.12 | Gross Subacute Infarctions any location | 0.9526 | 0.9215 | 0.9847 | 0.0040417 | 0.020786 |
| CALM3 | oligodendrocytes | Oli.12 | Gross Subacute Infarctions in Subcortex | 0.9028 | 0.8645 | 0.9428 | 3.82E-06 | 3.44E-05 |
| CALM3 | oligodendrocytes | Oli.12 | Gross chronic infarctions in subcortex | 1.0382 | 1.0149 | 1.0621 | 0.0012416 | 0.0074494 |
| CALM3 | oligodendrocytes | Oli.12 | Infarctions in Brainstem regardless of size/age | 1.108 | 1.0684 | 1.1491 | 3.29E-08 | 3.95E-07 |
| CALM3 | oligodendrocytes | Oli.12 | Micro Infarctions in Brainstem regardless of age | 1.2251 | 1.1663 | 1.2869 | 6.12E-16 | 2.20E-14 |
| CALM3 | oligodendrocytes | Oli.12 | Subacute Infarctions in Subcortex regardless of size | 0.9361 | 0.9047 | 0.9687 | 0.0001525 | 0.001098 |
| CALM3 | oligodendrocytes | Oli.13 | Chronic Infarctions in Cortex regardless of size | 0.9396 | 0.9063 | 0.9741 | 0.0007106 | 0.0255831 |
| CALM3 | oligodendrocytes | Oli.13 | Gross Acute Infarctions any location | 1.0942 | 1.0347 | 1.1571 | 0.0015959 | 0.0287271 |
| COL4A2 | astrocytes | Ast.1 | Gross Acute Infarctions in Cortex | 0.9417 | 0.9051 | 0.9798 | 0.0030062 | 0.0263043 |
| COL4A2 | astrocytes | Ast.1 | Gross Infarctions in Cortex regardless of age | 0.959 | 0.9407 | 0.9777 | 2.06E-05 | 0.0003605 |
| COL4A2 | astrocytes | Ast.1 | Gross chronic infarctions in cortex | 0.9465 | 0.9247 | 0.9687 | 3.49E-06 | 0.0001222 |
| COL4A2 | astrocytes | Ast.1 | Gross chronic infarctions regardless of location | 0.9679 | 0.9525 | 0.9835 | 6.68E-05 | 0.0007793 |
| COL4A2 | astrocytes | Ast.2 | Acute Infarctions regardless of size/location | 0.7176 | 0.6202 | 0.8302 | 8.13E-06 | 0.0002602 |
| COL4A2 | astrocytes | Ast.3 | Chronic Infarctions in Subcortex regardless of size | 1.0331 | 1.0096 | 1.0571 | 0.0055047 | 0.0261476 |
| COL4A2 | astrocytes | Ast.3 | Infarctions in Subcortex regardless of size/age | 1.0474 | 1.0244 | 1.0709 | 4.39E-05 | 0.0005561 |
| COL4A2 | astrocytes | Ast.3 | Micro Chronic Infarctions in Subcortex | 1.0529 | 1.0223 | 1.0843 | 0.0006104 | 0.0038659 |
| COL4A2 | astrocytes | Ast.3 | Micro Infarctions in Subcortex regardless of age | 1.0807 | 1.0525 | 1.1096 | 8.86E-09 | 3.37E-07 |
| COL4A2 | astrocytes | Ast.3 | Micro Subacute Infarctions in Subcortex | 1.1158 | 1.0675 | 1.1663 | 1.24E-06 | 2.36E-05 |

| | | | | | | | | |
|---|---|---|---|---|---|---|---|---|
| COL4A2 | astrocytes | Ast.3 | Micro subacute infarctions in cortex | 1.0847 | 1.0259 | 1.1468 | 0.0042648 | 0.0231515 |
| COL4A2 | astrocytes | Ast.3 | Micro subacute infarctions regardless of age | 1.0389 | 1.0104 | 1.0681 | 0.0070906 | 0.0299381 |
| COL4A2 | astrocytes | Ast.3 | Micro subacute infarctions regardless of location | 1.0761 | 1.0382 | 1.1153 | 5.96E-05 | 0.0005662 |
| COL4A2 | astrocytes | Ast.3 | Subacute Infarctions in Subcortex regardless of size | 1.0608 | 1.0265 | 1.0962 | 0.0004268 | 0.0032436 |
| COL4A2 | astrocytes | Ast.4 | Acute Infarctions in Cortex regardless of size | 1.0497 | 1.0168 | 1.0836 | 0.0028079 | 0.0176693 |
| COL4A2 | astrocytes | Ast.4 | Acute Infarctions in Subcortex regardless of size | 1.0598 | 1.0232 | 1.0976 | 0.0011848 | 0.0090047 |
| COL4A2 | astrocytes | Ast.4 | Acute Infarctions regardless of size/location | 1.0718 | 1.0452 | 1.0991 | 6.23E-08 | 2.37E-06 |
| COL4A2 | astrocytes | Ast.4 | Gross Acute Infarctions any location | 1.053 | 1.017 | 1.0903 | 0.0036104 | 0.0176693 |
| COL4A2 | astrocytes | Ast.4 | Gross Chronic Infarctions in Brainstem | 1.0442 | 1.0123 | 1.077 | 0.006227 | 0.0262919 |
| COL4A2 | astrocytes | Ast.4 | Gross Infarctions in Brainstem regardless of age | 1.0517 | 1.0229 | 1.0812 | 0.0003687 | 0.0035027 |
| COL4A2 | astrocytes | Ast.4 | Micro Acute Infarctions in Cortex | 1.0717 | 1.0227 | 1.123 | 0.0037198 | 0.0176693 |
| COL4A2 | astrocytes | Ast.4 | Micro Acute Infarctions in Subcortex | 1.0785 | 1.0378 | 1.1209 | 0.0001201 | 0.0015207 |
| COL4A2 | astrocytes | Ast.4 | Micro Acute Infarctions regardless of location | 1.0748 | 1.0412 | 1.1094 | 8.41E-06 | 0.0001598 |
| COL4A2 | astrocytes | Ast.5 | Acute Infarctions in Cortex regardless of size | 1.0215 | 1.0026 | 1.0408 | 0.0257542 | 0.0487975 |
| COL4A2 | astrocytes | Ast.5 | Acute Infarctions regardless of size/location | 1.0291 | 1.013 | 1.0454 | 0.0003518 | 0.0015832 |
| COL4A2 | astrocytes | Ast.5 | Chronic Infarctions in Brainstem regardless of size | 1.0453 | 1.0106 | 1.0812 | 0.0101198 | 0.0202395 |
| COL4A2 | astrocytes | Ast.5 | Chronic Infarctions in Subcortex regardless of size | 0.9816 | 0.9694 | 0.9939 | 0.0034835 | 0.0073768 |
| COL4A2 | astrocytes | Ast.5 | Chronic infarctions regardless of size/location | 0.9791 | 0.9671 | 0.9913 | 0.0008044 | 0.0026327 |
| COL4A2 | astrocytes | Ast.5 | Gross Acute Infarctions any location | 1.0309 | 1.0111 | 1.0511 | 0.0021463 | 0.005519 |
| COL4A2 | astrocytes | Ast.5 | Gross Chronic Infarctions in Brainstem | 1.0573 | 1.0226 | 1.0932 | 0.0010693 | 0.003208 |
| COL4A2 | astrocytes | Ast.5 | Gross Infarctions in Cortex regardless of age | 0.9725 | 0.9573 | 0.9879 | 0.0005041 | 0.0018148 |
| COL4A2 | astrocytes | Ast.5 | Gross Subacute Infarctions any location | 1.0538 | 1.0374 | 1.0705 | 6.00E-11 | 4.32E-10 |
| COL4A2 | astrocytes | Ast.5 | Gross Subacute Infarctions in Subcortex | 1.0928 | 1.072 | 1.1141 | 1.45E-19 | 5.22E-18 |
| COL4A2 | astrocytes | Ast.5 | Gross chronic infarctions in cortex | 0.9596 | 0.9407 | 0.9789 | 5.10E-05 | 0.0002623 |
| COL4A2 | astrocytes | Ast.5 | Gross infarctions in subcortex regardless of age | 1.0195 | 1.0072 | 1.032 | 0.0018489 | 0.0051199 |
| COL4A2 | astrocytes | Ast.5 | Micro Chronic Infarctions in Subcortex | 0.9752 | 0.9595 | 0.9912 | 0.0025372 | 0.0060893 |
| COL4A2 | astrocytes | Ast.5 | Micro Infarctions in Subcortex regardless of age | 1.0195 | 1.0066 | 1.0325 | 0.002883 | 0.0064868 |
| COL4A2 | astrocytes | Ast.5 | Micro Subacute Infarctions in Subcortex | 1.0604 | 1.0442 | 1.0768 | 7.27E-14 | 1.31E-12 |
| COL4A2 | astrocytes | Ast.5 | Micro subacute infarctions in cortex | 1.0525 | 1.0226 | 1.0832 | 0.0004964 | 0.0018148 |
| COL4A2 | astrocytes | Ast.5 | Micro subacute infarctions regardless of location | 1.056 | 1.04 | 1.0722 | 2.51E-12 | 2.26E-11 |
| COL4A2 | astrocytes | Ast.5 | Subacute Infarctions in Subcortex regardless of size | 1.0548 | 1.0393 | 1.0705 | 1.68E-12 | 2.02E-11 |
| COL4A2 | astrocytes | Ast.5 | Subacute Infarctions regardless of size/location | 1.0397 | 1.025 | 1.0545 | 8.07E-08 | 4.84E-07 |
| COL4A2 | astrocytes | Ast.6 | Acute Infarctions in Subcortex regardless of size | 1.1246 | 1.0561 | 1.1975 | 0.0002485 | 0.0019878 |
| COL4A2 | astrocytes | Ast.6 | Acute Infarctions regardless of size/location | 1.0643 | 1.0164 | 1.1144 | 0.0079402 | 0.0230989 |

| | | | | | | | | |
|---|---|---|---|---|---|---|---|---|
| COL4A2 | astrocytes | Ast.6 | Chronic Infarctions in Subcortex regardless of size | 1.0625 | 1.017 | 1.11 | 0.0065738 | 0.0230989 |
| COL4A2 | astrocytes | Ast.6 | Gross Subacute Infarctions any location | 1.0664 | 1.0145 | 1.121 | 0.0115969 | 0.0265071 |
| COL4A2 | astrocytes | Ast.6 | Gross chronic infarctions in cortex | 0.9018 | 0.8427 | 0.9651 | 0.0028035 | 0.012816 |
| COL4A2 | astrocytes | Ast.6 | Gross chronic infarctions in subcortex | 1.0961 | 1.0453 | 1.1494 | 0.0001513 | 0.0016139 |
| COL4A2 | astrocytes | Ast.6 | Gross infarctions in subcortex regardless of age | 1.066 | 1.0176 | 1.1166 | 0.0070032 | 0.0230989 |
| COL4A2 | astrocytes | Ast.6 | Gross subacute infarctions in cortex | 1.0939 | 1.0326 | 1.1588 | 0.0022966 | 0.0122483 |
| COL4A2 | astrocytes | Ast.6 | Infarctions in Subcortex regardless of size/age | 1.1158 | 1.0714 | 1.162 | 1.21E-07 | 3.87E-06 |
| COL4A2 | astrocytes | Ast.6 | Micro Infarctions in Subcortex regardless of age | 1.06 | 1.0156 | 1.1064 | 0.0076254 | 0.0230989 |
| COL4A2 | astrocytes | Ast.6 | Micro Subacute Infarctions in Subcortex | 1.0832 | 1.02 | 1.1504 | 0.0091585 | 0.0238402 |
| COL4A2 | astrocytes | Ast.6 | Micro subacute infarctions regardless of location | 1.1087 | 1.048 | 1.1729 | 0.0003276 | 0.0020967 |
| COL4A2 | astrocytes | Ast.6 | Subacute Infarctions in Cortex regardless of size | 1.1095 | 1.0527 | 1.1694 | 0.0001071 | 0.0016139 |
| COL4A2 | astrocytes | Ast.6 | Subacute Infarctions regardless of size/location | 1.0618 | 1.0146 | 1.1112 | 0.0096851 | 0.0238402 |
| COL4A2 | endothelial | End.1 | Gross chronic infarctions in subcortex | 0.7704 | 0.6425 | 0.9237 | 0.0048508 | 0.0463618 |
| COL4A2 | endothelial | End.1 | Gross chronic infarctions regardless of location | 0.7898 | 0.6695 | 0.9318 | 0.0051513 | 0.0463618 |
| COL4A2 | endothelial | End.3 | Acute Infarctions regardless of size/location | 1.3234 | 1.1551 | 1.5163 | 5.41E-05 | 0.0004599 |
| COL4A2 | endothelial | End.3 | Chronic infarctions regardless of size/location | 0.7981 | 0.7116 | 0.8951 | 0.0001169 | 0.0006624 |
| COL4A2 | endothelial | End.3 | Chronic microinfarcts regardless of location | 0.7961 | 0.6808 | 0.931 | 0.0042974 | 0.0146111 |
| COL4A2 | endothelial | End.3 | Gross Acute Infarctions any location | 1.4787 | 1.2731 | 1.7175 | 3.02E-07 | 5.13E-06 |
| COL4A2 | endothelial | End.3 | Gross chronic infarctions regardless of location | 0.8424 | 0.7506 | 0.9453 | 0.00355 | 0.0146111 |
| COL4A2 | endothelial | End.3 | Micro Chronic Infarctions in Subcortex | 0.7813 | 0.642 | 0.9509 | 0.0138004 | 0.0391012 |
| COL4A2 | endothelial | End.4 | Acute Infarctions regardless of size/location | 1.3912 | 1.2132 | 1.5952 | 2.26E-06 | 2.03E-05 |
| COL4A2 | endothelial | End.4 | Chronic infarctions regardless of size/location | 0.846 | 0.7685 | 0.9313 | 0.0006484 | 0.0023341 |
| COL4A2 | endothelial | End.4 | Gross Acute Infarctions any location | 1.4882 | 1.2816 | 1.7281 | 1.84E-07 | 3.31E-06 |
| COL4A2 | endothelial | End.4 | Gross Acute Infarctions in Cortex | 1.4089 | 1.2049 | 1.6475 | 1.74E-05 | 0.0001044 |
| COL4A2 | endothelial | End.4 | Gross Chronic Infarctions in Brainstem | 0.6812 | 0.499 | 0.93 | 0.015658 | 0.0399295 |
| COL4A2 | endothelial | End.4 | Gross chronic infarctions in cortex | 0.8285 | 0.7076 | 0.97 | 0.0193489 | 0.0399295 |
| COL4A2 | endothelial | End.4 | Gross chronic infarctions in subcortex | 0.8813 | 0.7924 | 0.9803 | 0.0199647 | 0.0399295 |
| COL4A2 | endothelial | End.4 | Gross chronic infarctions regardless of location | 0.8339 | 0.7532 | 0.9232 | 0.0004657 | 0.0020956 |
| COL4A2 | endothelial | End.4 | Micro Acute Infarctions regardless of location | 1.3087 | 1.0502 | 1.6308 | 0.016548 | 0.0399295 |
| COL4A2 | endothelial | Fib.2 | Chronic infarctions regardless of size/location | 0.8193 | 0.7213 | 0.9305 | 0.0021524 | 0.0139909 |
| COL4A2 | endothelial | Fib.2 | Gross chronic infarctions regardless of location | 0.7837 | 0.6752 | 0.9095 | 0.0013333 | 0.0139909 |
| CALD1 | astrocytes | Ast.1 | Chronic Infarctions in Brainstem regardless of size | 1.036 | 1.0055 | 1.0675 | 0.0202855 | 0.0422326 |
| CALD1 | astrocytes | Ast.1 | Chronic Infarctions in Cortex regardless of size | 0.9803 | 0.9639 | 0.9969 | 0.020513 | 0.0422326 |
| CALD1 | astrocytes | Ast.1 | Gross Acute Infarctions any location | 0.9574 | 0.9238 | 0.9922 | 0.016953 | 0.0403489 |

| | | | | | | | | |
|---|---|---|---|---|---|---|---|---|
| CALD1 | astrocytes | Ast.1 | Gross Acute Infarctions in Cortex | 0.94 | 0.9057 | 0.9755 | 0.0010811 | 0.0037838 |
| CALD1 | astrocytes | Ast.1 | Gross Infarctions in Brainstem regardless of age | 1.0527 | 1.019 | 1.0875 | 0.0019836 | 0.0063116 |
| CALD1 | astrocytes | Ast.1 | Gross Infarctions in Cortex regardless of age | 0.9673 | 0.9499 | 0.985 | 0.0003305 | 0.0016524 |
| CALD1 | astrocytes | Ast.1 | Gross chronic infarctions in cortex | 0.9681 | 0.9475 | 0.9891 | 0.0030928 | 0.0090207 |
| CALD1 | astrocytes | Ast.1 | Infarctions in Brainstem regardless of size/age | 1.0498 | 1.0235 | 1.0769 | 0.0001775 | 0.0010352 |
| CALD1 | astrocytes | Ast.1 | Micro Acute Infarctions regardless of location | 1.1039 | 1.0521 | 1.1582 | 5.57E-05 | 0.000427 |
| CALD1 | astrocytes | Ast.1 | Micro Chronic Infarctions in Subcortex | 1.0244 | 1.0052 | 1.0439 | 0.0124718 | 0.033578 |
| CALD1 | astrocytes | Ast.1 | Micro Infarctions in Subcortex regardless of age | 1.0363 | 1.0184 | 1.0545 | 6.10E-05 | 0.000427 |
| CALD1 | astrocytes | Ast.1 | Micro Subacute Infarctions in Subcortex | 1.0802 | 1.0479 | 1.1136 | 6.67E-07 | 1.17E-05 |
| CALD1 | astrocytes | Ast.1 | Micro subacute infarctions regardless of age | 1.0222 | 1.0029 | 1.0418 | 0.0240571 | 0.0467777 |
| CALD1 | astrocytes | Ast.1 | Micro subacute infarctions regardless of location | 1.0733 | 1.0475 | 1.0998 | 1.29E-08 | 4.52E-07 |
| CALD1 | astrocytes | Ast.1 | Subacute Infarctions in Brainstem regardless of size | 1.0771 | 1.0317 | 1.1246 | 0.000731 | 0.0028429 |
| CALD1 | astrocytes | Ast.1 | Subacute Infarctions in Cortex regardless of size | 1.0307 | 1.0054 | 1.0567 | 0.0172924 | 0.0403489 |
| CALD1 | astrocytes | Ast.1 | Subacute Infarctions in Subcortex regardless of size | 1.0467 | 1.0237 | 1.0703 | 5.89E-05 | 0.000427 |
| CALD1 | astrocytes | Ast.1 | Subacute Infarctions regardless of size/location | 1.0324 | 1.0135 | 1.0517 | 0.0007202 | 0.0028429 |
| CALD1 | astrocytes | Ast.2 | Acute Infarctions regardless of size/location | 1.1454 | 1.0611 | 1.2363 | 0.000497 | 0.001988 |
| CALD1 | astrocytes | Ast.2 | Chronic Infarctions in Brainstem regardless of size | 1.1132 | 1.0348 | 1.1976 | 0.0039928 | 0.0106476 |
| CALD1 | astrocytes | Ast.2 | Chronic Infarctions in Subcortex regardless of size | 1.0687 | 1.0383 | 1.1001 | 6.62E-06 | 3.53E-05 |
| CALD1 | astrocytes | Ast.2 | Chronic infarctions regardless of size/location | 1.1018 | 1.07 | 1.1346 | 8.48E-11 | 1.02E-09 |
| CALD1 | astrocytes | Ast.2 | Chronic microinfarcts (regardless of location) | 1.0434 | 1.004 | 1.0844 | 0.0305016 | 0.0443659 |
| CALD1 | astrocytes | Ast.2 | Gross Chronic Infarctions in Brainstem | 1.126 | 1.0448 | 1.2134 | 0.0018774 | 0.0066132 |
| CALD1 | astrocytes | Ast.2 | Gross Infarctions in Brainstem regardless of age | 1.1248 | 1.0437 | 1.2122 | 0.0020666 | 0.0066132 |
| CALD1 | astrocytes | Ast.2 | Gross Infarctions in Cortex regardless of age | 1.0451 | 1.007 | 1.0847 | 0.0198727 | 0.0334699 |
| CALD1 | astrocytes | Ast.2 | Gross Subacute Infarctions any location | 1.0904 | 1.0539 | 1.1282 | 6.47E-07 | 4.67E-06 |
| CALD1 | astrocytes | Ast.2 | Gross Subacute Infarctions in Subcortex | 1.0909 | 1.054 | 1.129 | 7.30E-07 | 4.67E-06 |
| CALD1 | astrocytes | Ast.2 | Gross chronic infarctions in subcortex | 1.0431 | 1.0128 | 1.0744 | 0.0050925 | 0.0122861 |
| CALD1 | astrocytes | Ast.2 | Gross chronic infarctions regardless of location | 1.0656 | 1.0358 | 1.0962 | 1.11E-05 | 5.07E-05 |
| CALD1 | astrocytes | Ast.2 | Gross infarctions in subcortex regardless of age | 1.0998 | 1.0685 | 1.1319 | 9.55E-11 | 1.02E-09 |
| CALD1 | astrocytes | Ast.2 | Infarctions in Brainstem regardless of size/age | 1.108 | 1.0303 | 1.1916 | 0.0057274 | 0.0122861 |
| CALD1 | astrocytes | Ast.2 | Infarctions in Subcortex regardless of size/age | 1.106 | 1.0741 | 1.1387 | 1.41E-11 | 4.51E-10 |
| CALD1 | astrocytes | Ast.2 | Micro Chronic Infarctions in Subcortex | 1.078 | 1.0255 | 1.1333 | 0.0032148 | 0.0093521 |
| CALD1 | astrocytes | Ast.2 | Micro Infarctions in Subcortex regardless of age | 1.0438 | 1.0058 | 1.0832 | 0.0235536 | 0.0358912 |
| CALD1 | astrocytes | Ast.2 | Micro Subacute Infarctions in Subcortex | 0.9217 | 0.8698 | 0.9766 | 0.0057591 | 0.0122861 |
| CALD1 | astrocytes | Ast.2 | Micro subacute infarctions regardless of location | 0.9315 | 0.8833 | 0.9823 | 0.0087625 | 0.017525 |

| | | | | | | | | |
|---|---|---|---|---|---|---|---|---|
| CALD1 | astrocytes | Ast.2 | Subacute Infarctions in Cortex regardless of size | 1.0681 | 1.0096 | 1.13 | 0.021986 | 0.0351776 |
| CALD1 | astrocytes | Ast.2 | Subacute Infarctions in Subcortex regardless of size | 1.0388 | 1.0065 | 1.0721 | 0.0182115 | 0.0323759 |
| CALD1 | astrocytes | Ast.2 | Subacute Infarctions regardless of size/location | 1.0392 | 1.0074 | 1.072 | 0.0151841 | 0.0285818 |
| CALD1 | astrocytes | Ast.4 | Micro Acute Infarctions in Subcortex | 1.0929 | 1.0296 | 1.1601 | 0.0035294 | 0.0447057 |
| CALD1 | astrocytes | Ast.4 | Micro subacute infarctions in cortex | 1.1189 | 1.0587 | 1.1825 | 6.81E-05 | 0.0025878 |
| CALD1 | astrocytes | Ast.4 | Subacute Infarctions in Cortex regardless of size | 1.0526 | 1.0195 | 1.0868 | 0.0016795 | 0.0319106 |
| CALD1 | astrocytes | Ast.5 | Acute Infarctions in Cortex regardless of size | 0.9443 | 0.9061 | 0.9841 | 0.0065077 | 0.0137811 |
| CALD1 | astrocytes | Ast.5 | Acute Infarctions in Subcortex regardless of size | 0.8405 | 0.7891 | 0.8953 | 6.87E-08 | 3.53E-07 |
| CALD1 | astrocytes | Ast.5 | Acute Infarctions regardless of size/location | 0.8975 | 0.8645 | 0.9317 | 1.45E-08 | 1.04E-07 |
| CALD1 | astrocytes | Ast.5 | Chronic Infarctions in Subcortex regardless of size | 1.0363 | 1.0114 | 1.0618 | 0.00402 | 0.009045 |
| CALD1 | astrocytes | Ast.5 | Gross Acute Infarctions in Cortex | 1.1142 | 1.0587 | 1.1725 | 3.29E-05 | 0.0001316 |
| CALD1 | astrocytes | Ast.5 | Gross Subacute Infarctions any location | 0.8882 | 0.8521 | 0.9258 | 2.14E-08 | 1.28E-07 |
| CALD1 | astrocytes | Ast.5 | Gross chronic infarctions in subcortex | 1.0766 | 1.0501 | 1.1037 | 6.12E-09 | 5.51E-08 |
| CALD1 | astrocytes | Ast.5 | Gross chronic infarctions regardless of location | 1.0499 | 1.0246 | 1.0757 | 9.06E-05 | 0.0003262 |
| CALD1 | astrocytes | Ast.5 | Gross infarctions in subcortex regardless of age | 1.0451 | 1.0198 | 1.0709 | 0.0004101 | 0.0011356 |
| CALD1 | astrocytes | Ast.5 | Gross subacute infarctions in cortex | 0.8265 | 0.7808 | 0.8749 | 5.21E-11 | 1.88E-09 |
| CALD1 | astrocytes | Ast.5 | Micro Acute Infarctions in Cortex | 0.8343 | 0.7895 | 0.8816 | 1.25E-10 | 2.25E-09 |
| CALD1 | astrocytes | Ast.5 | Micro Acute Infarctions regardless of location | 0.842 | 0.7979 | 0.8887 | 4.00E-10 | 4.80E-09 |
| CALD1 | astrocytes | Ast.5 | Micro Chronic Infarctions in Subcortex | 0.9498 | 0.9208 | 0.9798 | 0.0011684 | 0.0030044 |
| CALD1 | astrocytes | Ast.5 | Micro Infarctions in Subcortex regardless of age | 0.9581 | 0.9329 | 0.9839 | 0.0016143 | 0.0038742 |
| CALD1 | astrocytes | Ast.5 | Micro subacute infarctions regardless of age | 0.943 | 0.9147 | 0.9723 | 0.0001676 | 0.0005344 |
| CALD1 | astrocytes | Ast.5 | Subacute Infarctions in Cortex regardless of size | 0.8824 | 0.84 | 0.927 | 6.47E-07 | 2.91E-06 |
| CALD1 | astrocytes | Ast.5 | Subacute Infarctions regardless of size/location | 0.9396 | 0.9095 | 0.9707 | 0.0001781 | 0.0005344 |
| CALD1 | astrocytes | Ast.6 | Acute Infarctions in Cortex regardless of size | 1.1617 | 1.1082 | 1.2179 | 4.91E-10 | 3.93E-09 |
| CALD1 | astrocytes | Ast.6 | Acute Infarctions regardless of size/location | 1.1408 | 1.0918 | 1.192 | 4.12E-09 | 2.64E-08 |
| CALD1 | astrocytes | Ast.6 | Chronic Infarctions in Subcortex regardless of size | 0.8521 | 0.8144 | 0.8915 | 4.15E-12 | 1.19E-10 |
| CALD1 | astrocytes | Ast.6 | Chronic infarctions regardless of size/location | 0.9438 | 0.9079 | 0.9812 | 0.0034899 | 0.0093063 |
| CALD1 | astrocytes | Ast.6 | Chronic microinfarcts (regardless of location) | 0.8548 | 0.8141 | 0.8975 | 2.93E-10 | 3.13E-09 |
| CALD1 | astrocytes | Ast.6 | Gross Infarctions in Brainstem regardless of age | 1.1035 | 1.0181 | 1.1961 | 0.0166061 | 0.0332123 |
| CALD1 | astrocytes | Ast.6 | Gross Infarctions in Cortex regardless of age | 1.0477 | 1.0054 | 1.0918 | 0.026572 | 0.0472392 |
| CALD1 | astrocytes | Ast.6 | Gross Subacute Infarctions in Subcortex | 0.8719 | 0.7751 | 0.9808 | 0.0224272 | 0.042216 |
| CALD1 | astrocytes | Ast.6 | Gross chronic infarctions in cortex | 1.1299 | 1.0704 | 1.1928 | 9.83E-06 | 3.50E-05 |
| CALD1 | astrocytes | Ast.6 | Gross chronic infarctions in subcortex | 0.9095 | 0.8657 | 0.9556 | 0.0001672 | 0.0004863 |
| CALD1 | astrocytes | Ast.6 | Gross infarctions in subcortex regardless of age | 0.8905 | 0.8492 | 0.9337 | 1.60E-06 | 7.31E-06 |

| | | | | | | | | |
|---|---|---|---|---|---|---|---|---|
| CALD1 | astrocytes | Ast.6 | Infarctions in Cortex regardless of size/age | 1.0481 | 1.0087 | 1.089 | 0.0162571 | 0.0332123 |
| CALD1 | astrocytes | Ast.6 | Infarctions in Subcortex regardless of size/age | 0.8955 | 0.8622 | 0.9301 | 1.13E-08 | 6.03E-08 |
| CALD1 | astrocytes | Ast.6 | Micro Chronic Infarctions in Subcortex | 0.7885 | 0.7366 | 0.844 | 7.42E-12 | 1.19E-10 |
| CALD1 | astrocytes | Ast.6 | Micro Infarctions in Subcortex regardless of age | 0.9151 | 0.876 | 0.9558 | 6.54E-05 | 0.0002093 |
| CALD1 | astrocytes | Ast.6 | Micro Subacute Infarctions in Subcortex | 1.0805 | 1.0167 | 1.1483 | 0.0126533 | 0.0311466 |
| CALD1 | astrocytes | Ast.6 | Micro subacute infarctions regardless of age | 1.1071 | 1.0603 | 1.156 | 3.90E-06 | 1.56E-05 |
| CALD1 | astrocytes | Ast.6 | Micro subacute infarctions regardless of location | 1.0753 | 1.0145 | 1.1397 | 0.0144997 | 0.0331421 |
| CALD1 | astrocytes | Ast.7 | Chronic Infarctions in Subcortex regardless of size | 1.2019 | 1.1017 | 1.3112 | 3.44E-05 | 0.0001881 |
| CALD1 | astrocytes | Ast.7 | Chronic infarctions regardless of size/location | 1.2045 | 1.104 | 1.3142 | 2.84E-05 | 0.0001881 |
| CALD1 | astrocytes | Ast.7 | Gross chronic infarctions in subcortex | 1.2034 | 1.1024 | 1.3136 | 3.47E-05 | 0.0001881 |
| CALD1 | astrocytes | Ast.7 | Gross chronic infarctions regardless of location | 1.2006 | 1.1001 | 1.3102 | 4.15E-05 | 0.0001881 |
| CALD1 | astrocytes | Ast.7 | Gross infarctions in subcortex regardless of age | 1.1869 | 1.0884 | 1.2943 | 0.0001055 | 0.0003342 |
| CALD1 | astrocytes | Ast.7 | Infarctions in Subcortex regardless of size/age | 1.1969 | 1.0974 | 1.3054 | 4.95E-05 | 0.0001881 |
| CALD1 | astrocytes | Ast.9 | Chronic Infarctions in Cortex regardless of size | 0.9025 | 0.8281 | 0.9836 | 0.0194469 | 0.0364629 |
| CALD1 | astrocytes | Ast.9 | Chronic microinfarcts (regardless of location) | 1.075 | 1.0075 | 1.147 | 0.028929 | 0.0433935 |
| CALD1 | astrocytes | Ast.9 | Gross Infarctions in Cortex regardless of age | 1.1222 | 1.0454 | 1.2046 | 0.0014432 | 0.004362 |
| CALD1 | astrocytes | Ast.9 | Gross chronic infarctions in cortex | 0.8674 | 0.7651 | 0.9834 | 0.0263097 | 0.0433935 |
| CALD1 | astrocytes | Ast.9 | Gross chronic infarctions in subcortex | 0.8443 | 0.7838 | 0.9096 | 8.39E-06 | 6.29E-05 |
| CALD1 | astrocytes | Ast.9 | Gross chronic infarctions regardless of location | 0.8413 | 0.7815 | 0.9057 | 4.42E-06 | 6.29E-05 |
| CALD1 | astrocytes | Ast.9 | Infarctions in Cortex regardless of size/age | 1.0834 | 1.0147 | 1.1567 | 0.0164931 | 0.0353423 |
| CALD1 | astrocytes | Ast.9 | Micro Chronic Infarctions in Subcortex | 1.1347 | 1.0423 | 1.2352 | 0.0035386 | 0.0088465 |
| CALD1 | astrocytes | Ast.9 | Micro subacute infarctions regardless of age | 1.1776 | 1.0918 | 1.2701 | 2.28E-05 | 0.000114 |
| CALD1 | astrocytes | Ast.9 | Subacute Infarctions regardless of size/location | 0.8244 | 0.732 | 0.9285 | 0.001454 | 0.004362 |
| CALD1 | astrocytes | Ast.10 | Acute Infarctions in Cortex regardless of size | 1.2613 | 1.0716 | 1.4847 | 0.0052559 | 0.0391824 |
| CALD1 | astrocytes | Ast.10 | Acute Infarctions regardless of size/location | 1.258 | 1.0693 | 1.4799 | 0.0056255 | 0.0391824 |
| CALD1 | astrocytes | Ast.10 | Gross subacute infarctions in cortex | 1.2078 | 1.0555 | 1.382 | 0.0060281 | 0.0391824 |
| CALD1 | astrocytes | Ast.10 | Subacute Infarctions in Cortex regardless of size | 1.2079 | 1.0614 | 1.3747 | 0.0041946 | 0.0391824 |
| CALD1 | oligodendrocytes | Oli.2 | Gross Subacute Infarctions in Subcortex | 1.0937 | 1.0432 | 1.1467 | 0.000208 | 0.0039518 |
| CALD1 | oligodendrocytes | Oli.2 | Micro Chronic Infarctions in Subcortex | 0.9344 | 0.9047 | 0.965 | 3.75E-05 | 0.001425 |
| CALD1 | oligodendrocytes | Oli.4 | Acute Infarctions in Cortex regardless of size | 1.2004 | 1.1358 | 1.2687 | 9.62E-11 | 9.94E-10 |
| CALD1 | oligodendrocytes | Oli.4 | Acute Infarctions regardless of size/location | 1.1891 | 1.1257 | 1.256 | 5.66E-10 | 3.51E-09 |
| CALD1 | oligodendrocytes | Oli.4 | Chronic Infarctions in Cortex regardless of size | 1.0361 | 1.0076 | 1.0654 | 0.0127156 | 0.0202849 |
| CALD1 | oligodendrocytes | Oli.4 | Chronic Infarctions in Subcortex regardless of size | 1.0793 | 1.0508 | 1.1087 | 2.49E-08 | 1.10E-07 |
| CALD1 | oligodendrocytes | Oli.4 | Chronic infarctions regardless of size/location | 1.0822 | 1.0529 | 1.1123 | 1.68E-08 | 8.68E-08 |

| | | | | | | | | |
|---|---|---|---|---|---|---|---|---|
| CALD1 | oligodendrocytes | Oli.4 | Chronic microinfarcts (regardless of location) | 1.0503 | 1.0216 | 1.0797 | 0.0005111 | 0.0012189 |
| CALD1 | oligodendrocytes | Oli.4 | Gross Acute Infarctions any location | 1.1995 | 1.1344 | 1.2682 | 1.61E-10 | 1.25E-09 |
| CALD1 | oligodendrocytes | Oli.4 | Gross Acute Infarctions in Cortex | 1.2081 | 1.1424 | 1.2776 | 3.50E-11 | 7.80E-10 |
| CALD1 | oligodendrocytes | Oli.4 | Gross Infarctions in Cortex regardless of age | 1.0468 | 1.0151 | 1.0795 | 0.0035798 | 0.0065279 |
| CALD1 | oligodendrocytes | Oli.4 | Gross Subacute Infarctions any location | 1.0526 | 1.0201 | 1.0861 | 0.0013399 | 0.0027692 |
| CALD1 | oligodendrocytes | Oli.4 | Gross Subacute Infarctions in Subcortex | 1.0557 | 1.0231 | 1.0895 | 0.0007232 | 0.0016015 |
| CALD1 | oligodendrocytes | Oli.4 | Gross chronic infarctions in subcortex | 1.0721 | 1.0433 | 1.1017 | 5.29E-07 | 1.82E-06 |
| CALD1 | oligodendrocytes | Oli.4 | Gross chronic infarctions regardless of location | 1.0689 | 1.0408 | 1.0979 | 9.81E-07 | 3.04E-06 |
| CALD1 | oligodendrocytes | Oli.4 | Gross infarctions in subcortex regardless of age | 1.0948 | 1.0656 | 1.1248 | 5.03E-11 | 7.80E-10 |
| CALD1 | oligodendrocytes | Oli.4 | Infarctions in Cortex regardless of size/age | 1.0357 | 1.0074 | 1.0649 | 0.013087 | 0.0202849 |
| CALD1 | oligodendrocytes | Oli.4 | Infarctions in Subcortex regardless of size/age | 1.0803 | 1.0509 | 1.1105 | 4.11E-08 | 1.59E-07 |
| CALD1 | oligodendrocytes | Oli.4 | Micro Chronic Infarctions in Cortex | 1.1102 | 1.0636 | 1.1589 | 1.79E-06 | 5.04E-06 |
| CALD1 | oligodendrocytes | Oli.4 | Micro Subacute Infarctions in Subcortex | 0.9341 | 0.8914 | 0.9789 | 0.0043371 | 0.0074695 |
| CALD1 | oligodendrocytes | Oli.4 | Micro subacute infarctions regardless of age | 1.1029 | 1.0578 | 1.1499 | 4.26E-06 | 1.10E-05 |
| CALD1 | oligodendrocytes | Oli.4 | Micro subacute infarctions regardless of location | 0.9318 | 0.8895 | 0.976 | 0.0028489 | 0.0055197 |
| CALD1 | oligodendrocytes | Oli.10 | Acute Infarctions in Cortex regardless of size | 0.9529 | 0.9258 | 0.9809 | 0.0010904 | 0.005608 |
| CALD1 | oligodendrocytes | Oli.10 | Chronic infarctions regardless of size/location | 1.0215 | 1.0084 | 1.0349 | 0.0012549 | 0.0056469 |
| CALD1 | oligodendrocytes | Oli.10 | Gross Acute Infarctions any location | 0.9487 | 0.9183 | 0.9802 | 0.0015829 | 0.0063317 |
| CALD1 | oligodendrocytes | Oli.10 | Gross Acute Infarctions in Cortex | 0.9376 | 0.9045 | 0.9719 | 0.0004476 | 0.0030423 |
| CALD1 | oligodendrocytes | Oli.10 | Gross Infarctions in Cortex regardless of age | 0.9706 | 0.9551 | 0.9864 | 0.0002861 | 0.0025753 |
| CALD1 | oligodendrocytes | Oli.10 | Gross Subacute Infarctions any location | 0.9411 | 0.9212 | 0.9616 | 3.01E-08 | 3.61E-07 |
| CALD1 | oligodendrocytes | Oli.10 | Gross chronic infarctions regardless of location | 1.0172 | 1.0037 | 1.0308 | 0.0121589 | 0.039219 |
| CALD1 | oligodendrocytes | Oli.10 | Gross subacute infarctions in cortex | 0.9174 | 0.8908 | 0.9449 | 9.73E-09 | 1.75E-07 |
| CALD1 | oligodendrocytes | Oli.10 | Infarctions in Cortex regardless of size/age | 0.9822 | 0.9685 | 0.9961 | 0.0120025 | 0.039219 |
| CALD1 | oligodendrocytes | Oli.10 | Micro subacute infarctions in cortex | 1.1101 | 1.0725 | 1.1491 | 3.00E-09 | 1.08E-07 |
| CALD1 | oligodendrocytes | Oli.10 | Subacute Infarctions in Brainstem regardless of size | 0.9241 | 0.8839 | 0.9661 | 0.0005071 | 0.0030423 |
| CALD1 | oligodendrocytes | Oli.10 | Subacute Infarctions regardless of size/location | 0.9787 | 0.9623 | 0.9955 | 0.013073 | 0.039219 |
| CALD1 | oligodendrocytes | Oli.11 | Acute Infarctions in Cortex regardless of size | 0.9408 | 0.9009 | 0.9824 | 0.0056748 | 0.0119801 |
| CALD1 | oligodendrocytes | Oli.11 | Acute Infarctions in Subcortex regardless of size | 0.9436 | 0.9003 | 0.9889 | 0.0153117 | 0.0290923 |
| CALD1 | oligodendrocytes | Oli.11 | Chronic Infarctions in Brainstem regardless of size | 1.0724 | 1.0416 | 1.1042 | 2.73E-06 | 4.22E-05 |
| CALD1 | oligodendrocytes | Oli.11 | Gross Acute Infarctions any location | 0.9265 | 0.8867 | 0.968 | 0.0006444 | 0.0020407 |
| CALD1 | oligodendrocytes | Oli.11 | Gross Acute Infarctions in Cortex | 0.9277 | 0.882 | 0.9757 | 0.0035337 | 0.0083927 |
| CALD1 | oligodendrocytes | Oli.11 | Gross Chronic Infarctions in Brainstem | 1.0832 | 1.0473 | 1.1203 | 3.33E-06 | 4.22E-05 |
| CALD1 | oligodendrocytes | Oli.11 | Gross Infarctions in Brainstem regardless of age | 1.0541 | 1.022 | 1.0872 | 0.000852 | 0.0024903 |

| | | | | | | | | |
|---|---|---|---|---|---|---|---|---|
| CALD1 | oligodendrocytes | Oli.11 | Gross Infarctions in Cortex regardless of age | 0.9427 | 0.9235 | 0.9623 | 1.89E-08 | 7.18E-07 |
| CALD1 | oligodendrocytes | Oli.11 | Gross chronic infarctions in cortex | 0.9576 | 0.936 | 0.9798 | 0.0002097 | 0.0007967 |
| CALD1 | oligodendrocytes | Oli.11 | Gross chronic infarctions in subcortex | 1.0392 | 1.0215 | 1.0571 | 1.12E-05 | 9.42E-05 |
| CALD1 | oligodendrocytes | Oli.11 | Gross chronic infarctions regardless of location | 1.0277 | 1.0108 | 1.0448 | 0.0011961 | 0.0032465 |
| CALD1 | oligodendrocytes | Oli.11 | Gross infarctions in subcortex regardless of age | 1.0303 | 1.0136 | 1.0474 | 0.0003592 | 0.0012408 |
| CALD1 | oligodendrocytes | Oli.11 | Gross subacute infarctions in cortex | 0.9474 | 0.9101 | 0.9864 | 0.0085654 | 0.0171308 |
| CALD1 | oligodendrocytes | Oli.11 | Infarctions in Brainstem regardless of size/age | 1.0529 | 1.0261 | 1.0804 | 8.76E-05 | 0.0003699 |
| CALD1 | oligodendrocytes | Oli.11 | Infarctions in Cortex regardless of size/age | 0.9754 | 0.9585 | 0.9925 | 0.0050933 | 0.011385 |
| CALD1 | oligodendrocytes | Oli.11 | Micro Chronic Infarctions in Subcortex | 0.9531 | 0.9328 | 0.9739 | 1.24E-05 | 9.42E-05 |
| CALD1 | oligodendrocytes | Oli.11 | Micro Infarctions in Subcortex regardless of age | 0.9598 | 0.9417 | 0.9781 | 2.16E-05 | 0.0001368 |
| CALD1 | oligodendrocytes | Oli.11 | Micro Subacute Infarctions in Subcortex | 0.9393 | 0.9121 | 0.9672 | 2.80E-05 | 0.000152 |
| CALD1 | oligodendrocytes | Oli.11 | Micro subacute infarctions regardless of location | 0.9629 | 0.939 | 0.9874 | 0.0031486 | 0.0079764 |
| CALD1 | oligodendrocytes | Oli.11 | Subacute Infarctions in Subcortex regardless of size | 0.9724 | 0.949 | 0.9964 | 0.0246051 | 0.0445234 |
| CALD1 | oligodendrocytes | Oli.11 | Subacute Infarctions regardless of size/location | 0.958 | 0.938 | 0.9785 | 6.94E-05 | 0.0003297 |
| CALD1 | oligodendrocytes | Oli.12 | Chronic infarctions regardless of size/location | 1.0374 | 1.0142 | 1.0612 | 0.0014843 | 0.0178118 |
| CALD1 | oligodendrocytes | Oli.12 | Gross Infarctions in Cortex regardless of age | 1.0396 | 1.0125 | 1.0674 | 0.0038981 | 0.0350826 |
| CALD1 | oligodendrocytes | Oli.12 | Gross chronic infarctions in cortex | 1.0525 | 1.0206 | 1.0854 | 0.001131 | 0.0178118 |
| CALD1 | oligodendrocytes | Oli.12 | Gross chronic infarctions regardless of location | 1.0426 | 1.0188 | 1.067 | 0.0004091 | 0.0147288 |
| CALD1 | oligodendrocytes | Oli.13 | Chronic Infarctions in Subcortex regardless of size | 1.0698 | 1.0382 | 1.1023 | 1.01E-05 | 9.09E-05 |
| CALD1 | oligodendrocytes | Oli.13 | Chronic infarctions regardless of size/location | 1.0661 | 1.0338 | 1.0994 | 4.49E-05 | 0.0003233 |
| CALD1 | oligodendrocytes | Oli.13 | Gross Infarctions in Cortex regardless of age | 1.0503 | 1.0169 | 1.0849 | 0.0029371 | 0.0117482 |
| CALD1 | oligodendrocytes | Oli.13 | Gross chronic infarctions in cortex | 1.0753 | 1.0362 | 1.1159 | 0.0001214 | 0.0006243 |
| CALD1 | oligodendrocytes | Oli.13 | Gross chronic infarctions in subcortex | 1.0797 | 1.0468 | 1.1135 | 1.14E-06 | 2.05E-05 |
| CALD1 | oligodendrocytes | Oli.13 | Gross chronic infarctions regardless of location | 1.0752 | 1.0427 | 1.1087 | 3.68E-06 | 4.42E-05 |
| CALD1 | oligodendrocytes | Oli.13 | Gross infarctions in subcortex regardless of age | 1.0834 | 1.0507 | 1.1171 | 3.01E-07 | 1.08E-05 |
| CALD1 | oligodendrocytes | Oli.13 | Infarctions in Subcortex regardless of size/age | 1.061 | 1.0295 | 1.0935 | 0.0001202 | 0.0006243 |
| CALD1 | oligodendrocytes | Oli.13 | Micro subacute infarctions in cortex | 1.3074 | 1.1174 | 1.5298 | 0.0008239 | 0.0037077 |
| CALD1 | endothelial | Arteriole | Micro subacute infarctions regardless of location | 0.4105126 | 0.2456538 | 0.6860083 | 0.0006775 | 0.0094852 |
| CALD1 | endothelial | End.1 | Gross subacute infarctions any location | 1.3504727 | 1.1174798 | 1.6320444 | 0.0018734 | 0.0337219 |
| CALD1 | endothelial | End.3 | Acute Infarctions regardless of size/location | 1.4003393 | 1.0653225 | 1.8407104 | 0.0157969 | 0.0335684 |
| CALD1 | endothelial | End.3 | Chronic infarctions regardless of size/location | 0.6798127 | 0.5585778 | 0.8273608 | 0.0001176 | 0.0009997 |
| CALD1 | endothelial | End.3 | Chronic microinfarcts regardless of location | 0.5588713 | 0.41944 | 0.7446528 | 7.08E-05 | 0.0009997 |
| CALD1 | endothelial | End.3 | Gross chronic infarctions in cortex | 0.5580375 | 0.4011727 | 0.7762388 | 0.0005317 | 0.0030129 |
| CALD1 | endothelial | End.3 | Gross chronic infarctions in subcortex | 0.7060313 | 0.5623196 | 0.8864713 | 0.0027193 | 0.0100238 |

| | | | | | | | | |
|---|---|---|---|---|---|---|---|---|
| CALD1 | endothelial | End.3 | Gross chronic infarctions regardless of location | 0.7665947 | 0.6295802 | 0.9334275 | 0.0081509 | 0.0197951 |
| CALD1 | endothelial | End.3 | Micro Chronic Infarctions in Cortex | 0.5809334 | 0.4060948 | 0.8310464 | 0.0029482 | 0.0100238 |
| CALD1 | endothelial | End.3 | Micro Chronic Infarctions in Subcortex | 0.6083489 | 0.4286022 | 0.8634775 | 0.0054109 | 0.0153309 |
| CALD1 | endothelial | Peri.1 | Gross chronic infarctions in cortex | 1.1241082 | 1.0365321 | 1.2190837 | 0.0046979 | 0.0399321 |
| CALD1 | endothelial | Peri.1 | Gross chronic infarctions regardless of location | 1.0970768 | 1.0305981 | 1.1678436 | 0.0036723 | 0.0399321 |
| CALD1 | endothelial | Venule | Chronic microinfarcts regardless of location | 0.6398506 | 0.4700198 | 0.8710458 | 0.0045503 | 0.0409525 |
| CALD1 | endothelial | Venule | Micro Chronic Infarctions in Cortex | 0.498781 | 0.3178871 | 0.7826125 | 0.002474 | 0.0409525 |
| CALD1 | inhibitory | Inh.2 | Acute Infarctions in Subcortex regardless of size | 0.8574 | 0.8007 | 0.9181 | 1.05E-05 | 0.000399 |
| CALD1 | inhibitory | Inh.2 | Gross Acute Infarctions any location | 0.9095 | 0.8618 | 0.9599 | 0.0005677 | 0.0107859 |
| CALD1 | inhibitory | Inh.10 | Acute Infarctions in Cortex regardless of size | 0.9486 | 0.9149 | 0.9836 | 0.0043471 | 0.0235986 |
| CALD1 | inhibitory | Inh.10 | Acute Infarctions in Subcortex regardless of size | 0.9196 | 0.8791 | 0.962 | 0.0002657 | 0.0050474 |
| CALD1 | inhibitory | Inh.10 | Acute Infarctions regardless of size/location | 0.9497 | 0.92 | 0.9803 | 0.0014238 | 0.0135259 |
| CALD1 | inhibitory | Inh.10 | Gross Acute Infarctions any location | 0.929 | 0.8936 | 0.9658 | 0.0002014 | 0.0050474 |
| CALD1 | inhibitory | Inh.10 | Gross Acute Infarctions in Cortex | 0.9374 | 0.8992 | 0.9771 | 0.0022832 | 0.0173523 |
| CALD1 | inhibitory | Inh.10 | Micro Acute Infarctions in Cortex | 0.9157 | 0.8633 | 0.9713 | 0.0034189 | 0.0216531 |
| CALD1 | inhibitory | Inh.10 | Micro Acute Infarctions in Subcortex | 0.9059 | 0.8542 | 0.9608 | 0.0009887 | 0.012523 |
| CALD1 | inhibitory | Inh.10 | Micro Acute Infarctions regardless of location | 0.9383 | 0.8966 | 0.982 | 0.0060694 | 0.0288298 |
| CALD1 | inhibitory | Inh.15 | Acute Infarctions in Cortex regardless of size | 0.8264 | 0.7683 | 0.8889 | 2.93E-07 | 1.81E-06 |
| CALD1 | inhibitory | Inh.15 | Acute Infarctions in Subcortex regardless of size | 0.8535 | 0.7785 | 0.9358 | 0.0007439 | 0.0025022 |
| CALD1 | inhibitory | Inh.15 | Acute Infarctions regardless of size/location | 0.8676 | 0.8153 | 0.9233 | 7.71E-06 | 4.08E-05 |
| CALD1 | inhibitory | Inh.15 | Chronic Infarctions in Cortex regardless of size | 0.946 | 0.9133 | 0.9798 | 0.0019641 | 0.0055902 |
| CALD1 | inhibitory | Inh.15 | Chronic Infarctions in Subcortex regardless of size | 1.0367 | 1.0057 | 1.0687 | 0.0199857 | 0.0308113 |
| CALD1 | inhibitory | Inh.15 | Chronic microinfarcts (regardless of location) | 0.9533 | 0.9205 | 0.9873 | 0.0074369 | 0.0161861 |
| CALD1 | inhibitory | Inh.15 | Gross Acute Infarctions any location | 0.7949 | 0.7337 | 0.8613 | 1.98E-08 | 1.83E-07 |
| CALD1 | inhibitory | Inh.15 | Gross Acute Infarctions in Cortex | 0.7721 | 0.7072 | 0.843 | 7.84E-09 | 9.67E-08 |
| CALD1 | inhibitory | Inh.15 | Gross Chronic Infarctions in Brainstem | 0.8948 | 0.8168 | 0.9804 | 0.0170392 | 0.0299783 |
| CALD1 | inhibitory | Inh.15 | Gross Infarctions in Brainstem regardless of age | 0.8929 | 0.8229 | 0.9688 | 0.0064821 | 0.0149898 |
| CALD1 | inhibitory | Inh.15 | Gross Infarctions in Cortex regardless of age | 0.8788 | 0.8453 | 0.9137 | 7.70E-11 | 1.42E-09 |
| CALD1 | inhibitory | Inh.15 | Gross Subacute Infarctions any location | 0.9285 | 0.8835 | 0.9759 | 0.0034623 | 0.0085404 |
| CALD1 | inhibitory | Inh.15 | Gross chronic infarctions in cortex | 0.9365 | 0.8963 | 0.9784 | 0.0033406 | 0.0085404 |
| CALD1 | inhibitory | Inh.15 | Gross chronic infarctions in subcortex | 1.0524 | 1.0195 | 1.0864 | 0.0016322 | 0.0050325 |
| CALD1 | inhibitory | Inh.15 | Gross chronic infarctions regardless of location | 1.0418 | 1.0105 | 1.074 | 0.0084167 | 0.017301 |
| CALD1 | inhibitory | Inh.15 | Gross subacute infarctions in cortex | 0.8712 | 0.8112 | 0.9357 | 0.0001527 | 0.000565 |
| CALD1 | inhibitory | Inh.15 | Infarctions in Cortex regardless of size/age | 0.8874 | 0.8577 | 0.918 | 5.44E-12 | 2.01E-10 |

| | | | | | | | | |
|---|---|---|---|---|---|---|---|---|
| CALD1 | inhibitory | Inh.15 | Micro Acute Infarctions in Cortex | 0.8765 | 0.7859 | 0.9775 | 0.017825 | 0.0299783 |
| CALD1 | inhibitory | Inh.15 | Micro Acute Infarctions regardless of location | 0.9011 | 0.8255 | 0.9835 | 0.0197346 | 0.0308113 |
| CALD1 | inhibitory | Inh.15 | Micro Subacute Infarctions in Subcortex | 1.0674 | 1.0075 | 1.1309 | 0.0268992 | 0.0398108 |
| CALD1 | inhibitory | Inh.15 | Micro subacute infarctions in cortex | 0.774 | 0.6784 | 0.8832 | 0.0001414 | 0.000565 |
| CALD1 | inhibitory | Inh.15 | Micro subacute infarctions regardless of age | 0.9207 | 0.8836 | 0.9593 | 8.07E-05 | 0.0003732 |
| CALD1 | inhibitory | Inh.15 | Subacute Infarctions in Brainstem regardless of size | 0.8533 | 0.7549 | 0.9645 | 0.0111077 | 0.0205492 |
| CALD1 | inhibitory | Inh.15 | Subacute Infarctions in Cortex regardless of size | 0.8458 | 0.7936 | 0.9015 | 2.66E-07 | 1.81E-06 |
| CALD1 | inhibitory | Inh.15 | Subacute Infarctions regardless of size/location | 0.9479 | 0.9103 | 0.987 | 0.0094307 | 0.018365 |
| CALD1 | inhibitory | Inh.16 | Acute Infarctions in Cortex regardless of size | 0.844 | 0.7716 | 0.9232 | 0.000211 | 0.0035859 |
| CALD1 | inhibitory | Inh.16 | Acute Infarctions regardless of size/location | 0.8909 | 0.8263 | 0.9606 | 0.0026301 | 0.0111047 |
| CALD1 | inhibitory | Inh.16 | Chronic Infarctions in Cortex regardless of size | 0.9449 | 0.904 | 0.9876 | 0.0119822 | 0.0325232 |
| CALD1 | inhibitory | Inh.16 | Chronic microinfarcts (regardless of location) | 0.9439 | 0.9036 | 0.9861 | 0.0095969 | 0.0295853 |
| CALD1 | inhibitory | Inh.16 | Gross Acute Infarctions any location | 0.8426 | 0.7664 | 0.9265 | 0.0004044 | 0.0035859 |
| CALD1 | inhibitory | Inh.16 | Gross Acute Infarctions in Cortex | 0.8504 | 0.7669 | 0.943 | 0.0021155 | 0.0100487 |
| CALD1 | inhibitory | Inh.16 | Gross Infarctions in Cortex regardless of age | 0.9181 | 0.8753 | 0.9628 | 0.0004354 | 0.0035859 |
| CALD1 | inhibitory | Inh.16 | Gross Subacute Infarctions any location | 0.9299 | 0.8747 | 0.9886 | 0.0199123 | 0.0472918 |
| CALD1 | inhibitory | Inh.16 | Gross subacute infarctions in cortex | 0.8808 | 0.8096 | 0.9582 | 0.003143 | 0.0119433 |
| CALD1 | inhibitory | Inh.16 | Infarctions in Cortex regardless of size/age | 0.9172 | 0.8796 | 0.9564 | 5.08E-05 | 0.0019304 |
| CALD1 | inhibitory | Inh.16 | Micro Acute Infarctions in Cortex | 0.81 | 0.6956 | 0.9433 | 0.006698 | 0.0231386 |
| CALD1 | inhibitory | Inh.16 | Micro subacute infarctions regardless of age | 0.9359 | 0.8897 | 0.9844 | 0.0101213 | 0.0295853 |
| CALD1 | inhibitory | Inh.16 | Micro subacute infarctions regardless of location | 0.8924 | 0.832 | 0.9571 | 0.0014331 | 0.0077799 |
| CALD1 | inhibitory | Inh.16 | Subacute Infarctions in Brainstem regardless of size | 0.845 | 0.7341 | 0.9727 | 0.0189939 | 0.0472918 |
| CALD1 | inhibitory | Inh.16 | Subacute Infarctions in Cortex regardless of size | 0.878 | 0.8162 | 0.9444 | 0.0004718 | 0.0035859 |
| CALD1 | inhibitory | Inh.16 | Subacute Infarctions in Subcortex regardless of size | 0.9321 | 0.8779 | 0.9896 | 0.0213834 | 0.0477982 |
| CALD1 | inhibitory | Inh.16 | Subacute Infarctions regardless of size/location | 0.9194 | 0.874 | 0.967 | 0.0011188 | 0.0070859 |

**Supplementary Table 10. Mediation analyses of candidate gene expression, infarct phenotypes and AD neuropathologic traits in the ROSMAP dorsolateral prefrontal cortex.**

| | | | Predictor–mediator association | | Mediated effect (ACME) | | Direct effect (ADE) | | Proportion mediated | | Total effect | |
|---|---|---|---|---|---|---|---|---|---|---|---|---|
| **Predictor** | **Mediator** | **Outcome** | **b** | **p** | **b** | **p** | **b** | **p** | **b** | **p** | **b** | **p** |
| Amyloid | POMP | Global AD pathology burden | -0.01933 | 0.004 | 0.00339 | 0.002 | 0.40105 | 2.00E-06 | 0.00838 | 0.002 | 0.40444 | 2.00E-06 |
| Amyloid | POMP | Acute Infarctions in Subcortex regardless of size | -0.01933 | 0.004 | -0.00133 | 0.038 | -0.0107 | 0.11 | 0.10884 | 0.104 | -0.01225 | 0.07 |
| Tau | POMP | Global AD pathology burden | -0.02122 | 0.00016 | 0.0027 | 0.006 | 0.32936 | 2.00E-06 | 0.00813 | 0.006 | 0.33206 | 2.00E-06 |
| Tau | POMP | Gross subacute infarctions in cortex | -0.02122 | 0.00016 | 0.00103 | 0.048 | -0.0029 | 0.588 | -0.5619 | 0.738 | -0.00183 | 0.722 |
| Amyloid | CALD1 | Gross chronic infarctions regardless of location | 0.02941 | 0.002 | 0.00232 | 0.038 | 0.01445 | 0.254 | 0.13896 | 0.218 | 0.01673 | 0.188 |
| Amyloid | CALD1 | Gross Infarctions in Cortex regardless of age | 0.02941 | 0.002 | 0.00223 | 0.03 | 0.00691 | 0.512 | 0.24535 | 0.412 | 0.00908 | 0.386 |
| Tau | CALD1 | Gross Infarctions in Cortex regardless of age | 0.0208 | 0.00725 | 0.00169 | 0.04 | -0.0036 | 0.684 | -0.90254 | 0.852 | -0.00188 | 0.844 |
| Acute Infarctions in Subcortex regardless of size | POMP | Amyloid | 0.08345 | 0.01371 | -0.03142 | 0.034 | -0.2212 | 0.108 | 0.12437 | 0.1 | -0.25262 | 0.07 |
| Acute Infarctions in Subcortex regardless of size | POMP | Global AD pathology burden | 0.08345 | 0.01371 | -0.02689 | 0.032 | -0.1431 | 0.054 | 0.15822 | 0.06 | -0.16995 | 0.028 |
| Acute Infarctions in Subcortex regardless of size | POMP | Pathological AD | 0.08345 | 0.01371 | -0.01342 | 0.04 | -0.0266 | 0.688 | 0.33818 | 0.52 | -0.03967 | 0.528 |
| Acute Infarctions in Subcortex regardless of size | POMP | Tau | 0.08345 | 0.01371 | -0.05067 | 0.036 | -0.2376 | 0.2 | 0.17575 | 0.146 | -0.28829 | 0.126 |
| Micro Infarctions in Subcortex regardless of age | POMP | Tau | 0.03503 | 0.07042 | -0.02151 | 0.044 | -0.0672 | 0.488 | 0.24241 | 0.37 | -0.08873 | 0.354 |
| Gross chronic infarctions regardless of location | CALD1 | Amyloid | 0.04491 | 0.04133 | 0.01374 | 0.03 | 0.08282 | 0.254 | 0.14231 | 0.21 | 0.09656 | 0.188 |
| Gross Infarctions in Cortex regardless of age | CALD1 | Amyloid | 0.06188 | 0.01705 | 0.01832 | 0.022 | 0.05612 | 0.506 | 0.2461 | 0.4 | 0.07444 | 0.382 |
| Gross chronic infarctions regardless of location | CALD1 | Global AD pathology burden | 0.04491 | 0.04133 | 0.00507 | 0.048 | -0.0238 | 0.534 | -0.2713 | 0.622 | -0.01868 | 0.618 |

| | | | | | | | | | | | | |
|---|---|---|---|---|---|---|---|---|---|---|---|---|
| Gross Infarctions in Cortex regardless of age | CALD1 | Global AD pathology burden | 0.06188 | 0.01705 | 0.00691 | 0.048 | -0.0099 | 0.824 | -2.33419 | 0.938 | -0.00296 | 0.95 |
| Gross Infarctions in Cortex regardless of age | CALD1 | Tau | 0.06188 | 0.01705 | 0.01925 | 0.038 | -0.04 | 0.684 | -0.92871 | 0.85 | -0.02072 | 0.844 |
| COL4A2 | Acute Infarctions in Cortex regardless of size | amyloid | 0.72069 | 0.00032 | -0.02521 | 0.01 | -0.055 | 0.386 | 0.31442 | 0.208 | -0.08017 | 0.202 |
| COL4A2 | Acute Infarctions regardless of size/location | amyloid | 0.80952 | 6.4E-06 | -0.02923 | 0.01 | -0.0523 | 0.408 | 0.35836 | 0.21 | -0.08158 | 0.204 |

### Supplementary Table 11. Mediation analyses with cell type-specific candidate gene expression as the mediator between infarct phenotypes and AD neuropathologic traits in the ROSMAP dorsolateral prefrontal cortex.

| | | | | | Predictor–mediator association | | Mediated effect (ACME) | | Direct effect (ADE) | | Proportion mediated | | Total effect | |
|---|---|---|---|---|---|---|---|---|---|---|---|---|---|---|
| **predictor** | **mediator** | **outcome** | **cell** | **subcluster** | **b** | **p** | **b** | **p** | **b** | **p** | **b** | **p** | **b** | **p** |
| Gross Acute Infarctions in Cortex | CALM3 | Pathological AD | Astrocyte | Ast.2 | -0.021953 | 2.51E-08 | 0.01033 | 0.024 | 0.02671 | 0.72 | 0.27691 | 0.624 | 0.0373 | 0.632 |
| Gross Acute Infarctions in Cortex | CALM3 | Pathological AD | Astrocyte | Ast.5 | 0.02911 | 0.0178496 | -0.002198 | 0.008 | -0.23474 | 2.00E-06 | 0.00927 | 8.00E-03 | -0.2372 | 2.00E-06 |
| Gross Acute Infarctions in Cortex | CALM3 | Pathological AD | Astrocyte | Ast.6 | -0.079942 | 9.65E-05 | 0.001395 | 0.024 | -0.68763 | 2.00E-06 | -0.00204 | 2.40E-02 | -0.6852 | 2.00E-06 |
| Gross Acute Infarctions in Cortex | CALM3 | Pathological AD | Oligodendrocytes | Oli.4 | -0.020698 | 0.0002835 | 8.64E-05 | 0.016 | -0.51258 | 2.00E-06 | -0.00017 | 1.60E-02 | -0.5111 | 2.00E-06 |
| Gross Acute Infarctions in Cortex | CALM3 | Pathological AD | Oligodendrocytes | Oli.11 | 0.001636 | 0.8503092 | -0.000615 | 0.008 | -0.21925 | 2.00E-06 | 0.0028 | 8.00E-03 | -0.2198 | 2.00E-06 |
| Gross Acute Infarctions in Cortex | CALM3 | Pathological AD | Oligodendrocytes | Oli.13 | -0.00402 | 0.7758131 | -0.00039 | 0.036 | 0.10327 | 2.00E-06 | -0.00379 | 3.60E-02 | 0.1028 | 2.00E-06 |
| Gross Acute Infarctions any location | CALM3 | Pathological AD | Astrocyte | Ast.2 | -0.021953 | 2.51E-08 | 0.01033 | 0.024 | 0.02671 | 0.72 | 0.27691 | 0.624 | 0.0373 | 0.632 |
| Gross Acute Infarctions any location | CALM3 | Pathological AD | Astrocyte | Ast.6 | -0.079942 | 9.65E-05 | 0.001532 | 0.02 | -0.6747 | 2.00E-06 | -0.00228 | 0.02 | -0.6723 | 2.00E-06 |
| Gross Acute Infarctions any location | CALM3 | Pathological AD | Oligodendrocytes | Oli.4 | -0.020698 | 0.0002835 | 0.000124 | 0.016 | -0.5074 | 2.00E-06 | -0.00024 | 1.60E-02 | -0.5059 | 2.00E-06 |
| Gross Acute Infarctions any location | CALM3 | Pathological AD | Oligodendrocytes | Oli.11 | 0.001636 | 0.8503092 | -0.000596 | 2.00E-06 | -0.21885 | 2.00E-06 | 0.00271 | 2.00E-06 | -0.2194 | 2.00E-06 |
| Gross Acute Infarctions any location | CALM3 | Pathological AD | Oligodendrocytes | Oli.13 | -0.00402 | 0.7758131 | -0.000524 | 0.016 | 0.09234 | 2.00E-06 | -0.00571 | 1.60E-02 | 0.0917 | 2.00E-06 |
| Gross Chronic Infarctions in Brainstem | CALM3 | Pathological AD | Astrocyte | Ast.1 | 0.009976 | 0.1772914 | 0.000826 | 2.00E-06 | -0.15472 | 2.00E-06 | -0.00537 | 2.00E-06 | -0.1539 | 2.00E-06 |
| Gross Chronic Infarctions in Brainstem | CALM3 | Pathological AD | Astrocyte | Ast.2 | -0.021953 | 2.51E-08 | 0.000783 | 0.008 | 0.36525 | 2.00E-06 | 0.00212 | 8.00E-03 | 0.3691 | 2.00E-06 |
| Gross Chronic Infarctions in Brainstem | CALM3 | Pathological AD | Astrocyte | Ast.3 | 0.006513 | 0.7248505 | 0.001096 | 0.004 | -0.16638 | 2.00E-06 | -0.00663 | 4.00E-03 | -0.1654 | 2.00E-06 |
| Gross Chronic Infarctions in Brainstem | CALM3 | Pathological AD | Astrocyte | Ast.4 | -0.046379 | 2.02E-05 | 0.000645 | 2.00E-06 | -0.04771 | 2.00E-06 | -0.0137 | 2.00E-06 | -0.0471 | 2.00E-06 |
| Gross Chronic Infarctions in Brainstem | CALM3 | Pathological AD | Astrocyte | Ast.5 | 0.02911 | 0.0178496 | 0.002334 | 2.00E-06 | 0.32201 | 2.00E-06 | 0.00713 | 2.00E-06 | 0.3275 | 2.00E-06 |
| Gross Chronic Infarctions in Brainstem | CALM3 | Pathological AD | Oligodendrocytes | Oli.2 | 0.024064 | 0.0687984 | -0.000528 | 0.044 | -0.1091 | 2.00E-06 | 0.00482 | 4.40E-02 | -0.1096 | 2.00E-06 |
| Gross Chronic Infarctions in Brainstem | CALM3 | Pathological AD | Oligodendrocytes | Oli.11 | 0.001636 | 0.8503092 | 0.000923 | 2.00E-06 | -0.12288 | 2.00E-06 | -0.00756 | 2.00E-06 | -0.122 | 2.00E-06 |
| Gross chronic infarctions in cortex | CALM3 | Pathological AD | Astrocyte | Ast.5 | 0.02911 | 0.0178496 | -0.001455 | 2.00E-06 | 0.15214 | 2.00E-06 | -0.00967 | 2.00E-06 | 0.1504 | 2.00E-06 |
| Gross chronic infarctions in cortex | CALM3 | Pathological AD | Astrocyte | Ast.9 | 0.274467 | 4.65E-24 | -0.000238 | 0.028 | 0.38341 | 2.00E-06 | -0.00063 | 2.80E-02 | 0.3785 | 2.00E-06 |
| Gross chronic infarctions in cortex | CALM3 | Pathological AD | Oligodendrocytes | Oli.4 | -0.020698 | 0.0002835 | -0.000346 | 0.02 | 0.39797 | 2.00E-06 | -0.00087 | 0.02 | 0.3973 | 2.00E-06 |
| Gross chronic infarctions in cortex | CALM3 | Pathological AD | Oligodendrocytes | Oli.11 | 0.001636 | 0.8503092 | -0.000231 | 0.004 | 0.16119 | 2.00E-06 | -0.00143 | 4.00E-03 | 0.1609 | 2.00E-06 |
| Gross chronic infarctions in subcortex | CALM3 | Pathological AD | Astrocyte | Ast.1 | 0.009976 | 0.1772914 | -0.000318 | 2.00E-06 | 0.11427 | 2.00E-06 | -0.00279 | 2.00E-06 | 0.1139 | 2.00E-06 |
| Gross chronic infarctions in subcortex | CALM3 | Pathological AD | Astrocyte | Ast.2 | -0.021953 | 2.51E-08 | -0.001251 | 2.00E-06 | 0.07182 | 2.00E-06 | -0.01775 | 2.00E-06 | 0.0705 | 2.00E-06 |
| Gross chronic infarctions in subcortex | CALM3 | Pathological AD | Astrocyte | Ast.4 | -0.046379 | 2.02E-05 | -0.000189 | 0.004 | 0.1363 | 2.00E-06 | -0.00139 | 4.00E-03 | 0.1361 | 2.00E-06 |
| Gross chronic infarctions in subcortex | CALM3 | Pathological AD | Astrocyte | Ast.5 | 0.02911 | 0.0178496 | -0.005835 | 2.00E-06 | 0.11961 | 2.00E-06 | -0.0515 | 2.00E-06 | 0.1133 | 2.00E-06 |
| Gross chronic infarctions in subcortex | CALM3 | Pathological AD | Astrocyte | Ast.6 | -0.079942 | 9.65E-05 | -0.004767 | 2.00E-06 | -0.13049 | 2.00E-06 | 0.03549 | 2.00E-06 | -0.1343 | 2.00E-06 |
| Gross chronic infarctions in subcortex | CALM3 | Pathological AD | Astrocyte | Ast.7 | -0.201201 | 1.70E-06 | 0.018142 | 2.00E-06 | -0.02035 | 0.364 | -8.09298 | 0.876 | -0.0022 | 0.876 |

| | | | | | | | | | | | | | | |
|---|---|---|---|---|---|---|---|---|---|---|---|---|---|---|
| Gross chronic infarctions in subcortex | CALM3 | Pathological AD | Astrocyte | Ast.9 | 0.274467 | 4.65E-24 | -0.002388 | 0.04 | 0.17608 | 2.00E-06 | -0.01382 | 0.04 | 0.1728 | 2.00E-06 |
| Gross chronic infarctions in subcortex | CALM3 | Pathological AD | Astrocyte | Ast.10 | 0.110275 | 2.66E-06 | -0.000936 | 0.02 | 0.00608 | 0.436 | -0.18331 | 0.512 | 0.0051 | 0.5 |
| Gross chronic infarctions in subcortex | CALM3 | Pathological AD | Oligodendrocytes | Oli.2 | 0.024064 | 0.0687984 | -0.000149 | 0.048 | 0.06832 | 2.00E-06 | -0.00219 | 4.80E-02 | 0.0681 | 2.00E-06 |
| Gross chronic infarctions regardless of location | CALM3 | Pathological AD | Astrocyte | Ast.2 | -0.021953 | 2.51E-08 | -0.001658 | 2.00E-06 | 0.05229 | 2.00E-06 | -0.0328 | 2.00E-06 | 0.0506 | 2.00E-06 |
| Gross chronic infarctions regardless of location | CALM3 | Pathological AD | Astrocyte | Ast.4 | -0.046379 | 2.02E-05 | -0.000587 | 2.00E-06 | 0.10949 | 2.00E-06 | -0.00539 | 2.00E-06 | 0.1088 | 2.00E-06 |
| Gross chronic infarctions regardless of location | CALM3 | Pathological AD | Astrocyte | Ast.5 | 0.02911 | 0.0178496 | -0.004906 | 2.00E-06 | 0.0505 | 2.00E-06 | -0.10792 | 2.00E-06 | 0.0455 | 2.00E-06 |
| Gross chronic infarctions regardless of location | CALM3 | Pathological AD | Astrocyte | Ast.6 | -0.079942 | 9.65E-05 | -0.002119 | 2.00E-06 | -0.04038 | 2.00E-06 | 0.05005 | 2.00E-06 | -0.0423 | 2.00E-06 |
| Gross chronic infarctions regardless of location | CALM3 | Pathological AD | Astrocyte | Ast.7 | -0.201201 | 1.70E-06 | 0.017222 | 2.00E-06 | -0.03144 | 0.148 | -1.20644 | 0.524 | -0.0143 | 0.524 |
| Gross chronic infarctions regardless of location | CALM3 | Pathological AD | Astrocyte | Ast.9 | 0.274467 | 4.65E-24 | -0.002293 | 0.04 | 0.18266 | 2.00E-06 | -0.01277 | 0.04 | 0.1795 | 2.00E-06 |
| Gross chronic infarctions regardless of location | CALM3 | Pathological AD | Astrocyte | Ast.10 | 0.110275 | 2.66E-06 | -0.000468 | 0.04 | 0.01517 | 0.044 | -0.03192 | 9.20E-02 | 0.0147 | 0.052 |
| Gross subacute infarctions in cortex | CALM3 | Pathological AD | Astrocyte | Ast.1 | 0.009976 | 0.1772914 | 0.000262 | 0.012 | -0.04424 | 2.00E-06 | -0.00596 | 1.20E-02 | -0.044 | 2.00E-06 |
| Gross subacute infarctions in cortex | CALM3 | Pathological AD | Astrocyte | Ast.2 | -0.021953 | 2.51E-08 | 0.000657 | 0.008 | 0.36411 | 2.00E-06 | 0.00179 | 8.00E-03 | 0.3669 | 2.00E-06 |
| Gross subacute infarctions in cortex | CALM3 | Pathological AD | Astrocyte | Ast.5 | 0.02911 | 0.0178496 | -0.002214 | 2.00E-06 | 0.15753 | 2.00E-06 | -0.01429 | 2.00E-06 | 0.1549 | 2.00E-06 |
| Gross Subacute Infarctions in Subcortex | CALM3 | Pathological AD | Astrocyte | Ast.1 | 0.009976 | 0.1772914 | 0.000271 | 0.008 | -0.08119 | 2.00E-06 | -0.00335 | 8.00E-03 | -0.0809 | 2.00E-06 |
| Gross Subacute Infarctions in Subcortex | CALM3 | Pathological AD | Astrocyte | Ast.2 | -0.021953 | 2.51E-08 | 0.000572 | 0.004 | 0.2978 | 2.00E-06 | 0.00191 | 4.00E-03 | 0.2988 | 2.00E-06 |
| Gross Subacute Infarctions in Subcortex | CALM3 | Pathological AD | Astrocyte | Ast.3 | 0.006513 | 0.7248505 | 0.000746 | 0.004 | -0.03455 | 2.00E-06 | -0.02205 | 4.00E-03 | -0.0338 | 2.00E-06 |
| Gross Subacute Infarctions in Subcortex | CALM3 | Pathological AD | Astrocyte | Ast.4 | -0.046379 | 2.02E-05 | -0.001477 | 2.00E-06 | 0.00702 | 0.444 | -0.26687 | 0.564 | 0.0055 | 0.564 |
| Gross Subacute Infarctions in Subcortex | CALM3 | Pathological AD | Oligodendrocytes | Oli.2 | 0.024064 | 0.0687984 | 0.000539 | 0.016 | -0.04198 | 2.00E-06 | -0.01299 | 1.60E-02 | -0.0415 | 2.00E-06 |
| Gross Subacute Infarctions in Subcortex | CALM3 | Pathological AD | Oligodendrocytes | Oli.4 | -0.020698 | 0.0002835 | -0.000514 | 2.00E-06 | 0.46495 | 2.00E-06 | -0.00111 | 2.00E-06 | 0.4638 | 2.00E-06 |
| Gross Subacute Infarctions any location | CALM3 | Pathological AD | Astrocyte | Ast.1 | 0.009976 | 0.1772914 | 0.000168 | 0.024 | -0.03786 | 2.00E-06 | -0.00446 | 2.40E-02 | -0.0377 | 2.00E-06 |
| Gross Subacute Infarctions any location | CALM3 | Pathological AD | Astrocyte | Ast.2 | -0.021953 | 2.51E-08 | 0.00074 | 0.012 | 0.2873 | 2.00E-06 | 0.00256 | 1.20E-02 | 0.2886 | 2.00E-06 |
| Gross Subacute Infarctions any location | CALM3 | Pathological AD | Astrocyte | Ast.3 | 0.006513 | 0.7248505 | 0.000449 | 0.012 | -0.04119 | 2.00E-06 | -0.01102 | 1.20E-02 | -0.0408 | 2.00E-06 |
| Gross Subacute Infarctions any location | CALM3 | Pathological AD | Astrocyte | Ast.4 | -0.046379 | 2.02E-05 | -0.000781 | 2.00E-06 | 0.00195 | 0.884 | -0.67183 | 0.952 | 0.0012 | 0.952 |
| Gross Subacute Infarctions any location | CALM3 | Pathological AD | Oligodendrocytes | Oli.4 | -0.020698 | 0.0002835 | -0.000387 | 2.00E-06 | 0.463 | 2.00E-06 | -0.00084 | 2.00E-06 | 0.4621 | 2.00E-06 |
| Gross Infarctions in Brainstem regardless of age | CALM3 | Pathological AD | Astrocyte | Ast.1 | 0.009976 | 0.1772914 | 0.000667 | 2.00E-06 | -0.20009 | 2.00E-06 | -0.00334 | 2.00E-06 | -0.1994 | 2.00E-06 |
| Gross Infarctions in Brainstem regardless of age | CALM3 | Pathological AD | Astrocyte | Ast.2 | -0.021953 | 2.51E-08 | 0.000811 | 0.008 | 0.36373 | 2.00E-06 | 0.00221 | 8.00E-03 | 0.3676 | 2.00E-06 |
| Gross Infarctions in Brainstem regardless of age | CALM3 | Pathological AD | Astrocyte | Ast.3 | 0.006513 | 0.7248505 | 0.000606 | 0.036 | -0.23097 | 2.00E-06 | -0.00263 | 3.60E-02 | -0.2304 | 2.00E-06 |
| Gross Infarctions in Brainstem regardless of age | CALM3 | Pathological AD | Astrocyte | Ast.4 | -0.046379 | 2.02E-05 | 0.000705 | 2.00E-06 | -0.09102 | 2.00E-06 | -0.00781 | 2.00E-06 | -0.0904 | 2.00E-06 |
| Gross Infarctions in Brainstem regardless of age | CALM3 | Pathological AD | Astrocyte | Ast.5 | 0.02911 | 0.0178496 | 0.002267 | 2.00E-06 | 0.28121 | 2.00E-06 | 0.00795 | 2.00E-06 | 0.2852 | 2.00E-06 |
| Gross Infarctions in Brainstem regardless of age | CALM3 | Pathological AD | Astrocyte | Ast.6 | -0.079942 | 9.65E-05 | -0.002086 | 0.024 | -0.55282 | 2.00E-06 | 0.00376 | 2.40E-02 | -0.5554 | 2.00E-06 |
| Gross Infarctions in Brainstem regardless of age | CALM3 | Pathological AD | Oligodendrocytes | Oli.11 | 0.001636 | 0.8503092 | 0.000815 | 2.00E-06 | -0.17233 | 2.00E-06 | -0.00475 | 2.00E-06 | -0.1716 | 2.00E-06 |
| Gross Infarctions in Cortex regardless of age | CALM3 | Pathological AD | Astrocyte | Ast.2 | -0.021953 | 2.51E-08 | 0.001446 | 2.00E-06 | 0.05461 | 2.00E-06 | 0.02576 | 2.00E-06 | 0.0561 | 2.00E-06 |
| Gross Infarctions in Cortex regardless of age | CALM3 | Pathological AD | Astrocyte | Ast.4 | -0.046379 | 2.02E-05 | 0.000199 | 0.028 | 0.04612 | 2.00E-06 | 0.00429 | 2.80E-02 | 0.0463 | 2.00E-06 |
| Gross Infarctions in Cortex regardless of age | CALM3 | Pathological AD | Astrocyte | Ast.5 | 0.02911 | 0.0178496 | -0.002255 | 2.00E-06 | 0.11607 | 2.00E-06 | -0.01985 | 2.00E-06 | 0.1136 | 2.00E-06 |

| | | | | | | | | | | | | | | |
|---|---|---|---|---|---|---|---|---|---|---|---|---|---|---|
| Gross Infarctions in Cortex regardless of age | CALM3 | Pathological AD | Astrocyte | Ast.6 | -0.079942 | 9.65E-05 | 0.002281 | 0.02 | -0.24313 | 2.00E-06 | -0.00944 | 0.02 | -0.2416 | 2.00E-06 |
| Gross Infarctions in Cortex regardless of age | CALM3 | Pathological AD | Astrocyte | Ast.8 | 0.068868 | 0.1961649 | 0.009114 | 2.00E-06 | 0.11937 | 2.00E-06 | 0.06821 | 2.00E-06 | 0.1336 | 2.00E-06 |
| Gross Infarctions in Cortex regardless of age | CALM3 | Pathological AD | Astrocyte | Ast.9 | 0.274467 | 4.65E-24 | -0.000391 | 2.00E-06 | 0.47104 | 2.00E-06 | -0.00085 | 2.00E-06 | 0.4595 | 2.00E-06 |
| Gross Infarctions in Cortex regardless of age | CALM3 | Pathological AD | Oligodendrocytes | Oli.11 | 0.001636 | 0.8503092 | -0.000327 | 2.00E-06 | 0.12694 | 2.00E-06 | -0.00258 | 2.00E-06 | 0.1265 | 2.00E-06 |
| Gross infarctions in subcortex regardless of age | CALM3 | Pathological AD | Astrocyte | Ast.1 | 0.009976 | 0.1772914 | -0.000169 | 2.00E-06 | 0.09926 | 2.00E-06 | -0.0017 | 2.00E-06 | 0.0991 | 2.00E-06 |
| Gross infarctions in subcortex regardless of age | CALM3 | Pathological AD | Astrocyte | Ast.2 | -0.021953 | 2.51E-08 | -0.00131 | 2.00E-06 | 0.09597 | 2.00E-06 | -0.01386 | 2.00E-06 | 0.0946 | 2.00E-06 |
| Gross infarctions in subcortex regardless of age | CALM3 | Pathological AD | Astrocyte | Ast.4 | -0.046379 | 2.02E-05 | -0.000482 | 2.00E-06 | 0.1161 | 2.00E-06 | -0.00417 | 2.00E-06 | 0.1156 | 2.00E-06 |
| Gross infarctions in subcortex regardless of age | CALM3 | Pathological AD | Astrocyte | Ast.5 | 0.02911 | 0.0178496 | -0.003561 | 2.00E-06 | 0.13199 | 2.00E-06 | -0.02779 | 2.00E-06 | 0.1281 | 2.00E-06 |
| Gross infarctions in subcortex regardless of age | CALM3 | Pathological AD | Astrocyte | Ast.6 | -0.079942 | 9.65E-05 | -0.003713 | 2.00E-06 | -0.09381 | 2.00E-06 | 0.0383 | 2.00E-06 | -0.0969 | 2.00E-06 |
| Gross infarctions in subcortex regardless of age | CALM3 | Pathological AD | Astrocyte | Ast.7 | -0.201201 | 1.70E-06 | 0.017343 | 2.00E-06 | -0.02933 | 0.18 | -1.44122 | 0.58 | -0.012 | 0.58 |
| Gross infarctions in subcortex regardless of age | CALM3 | Pathological AD | Astrocyte | Ast.9 | 0.274467 | 4.65E-24 | -0.002922 | 0.008 | 0.25305 | 2.00E-06 | -0.01177 | 8.00E-03 | 0.2483 | 2.00E-06 |
| Gross infarctions in subcortex regardless of age | CALM3 | Pathological AD | Oligodendrocytes | Oli.4 | -0.020698 | 0.0002835 | -0.000402 | 0.028 | 0.31862 | 2.00E-06 | -0.00126 | 2.80E-02 | 0.3182 | 2.00E-06 |
| Micro Acute Infarctions in Cortex | CALM3 | Pathological AD | Astrocyte | Ast.3 | 0.006513 | 0.7248505 | -0.000525 | 2.00E-06 | 0.3041 | 2.00E-06 | -0.00174 | 2.00E-06 | 0.3024 | 2.00E-06 |
| Micro Acute Infarctions in Cortex | CALM3 | Pathological AD | Astrocyte | Ast.4 | -0.046379 | 2.02E-05 | 0.000321 | 0.016 | 0.29366 | 2.00E-06 | 0.00109 | 1.60E-02 | 0.2946 | 2.00E-06 |
| Micro Acute Infarctions in Cortex | CALM3 | Pathological AD | Astrocyte | Ast.5 | 0.02911 | 0.0178496 | -0.001359 | 0.012 | 0.24262 | 2.00E-06 | -0.00565 | 1.20E-02 | 0.2406 | 2.00E-06 |
| Micro Acute Infarctions regardless of location | CALM3 | Pathological AD | Astrocyte | Ast.1 | 0.009976 | 0.1772914 | -0.001243 | 2.00E-06 | -0.01162 | 0.448 | 0.09674 | 0.408 | -0.0129 | 0.408 |
| Micro Acute Infarctions regardless of location | CALM3 | Pathological AD | Astrocyte | Ast.3 | 0.006513 | 0.7248505 | -0.001166 | 2.00E-06 | 0.11222 | 2.00E-06 | -0.01052 | 2.00E-06 | 0.1108 | 2.00E-06 |
| Micro Acute Infarctions regardless of location | CALM3 | Pathological AD | Astrocyte | Ast.4 | -0.046379 | 2.02E-05 | 0.000509 | 0.004 | 0.16084 | 2.00E-06 | 0.00315 | 4.00E-03 | 0.1615 | 2.00E-06 |
| Micro Chronic Infarctions in Cortex | CALM3 | Pathological AD | Astrocyte | Ast.1 | 0.009976 | 0.1772914 | 0.000214 | 2.00E-06 | 0.03079 | 2.00E-06 | 0.0069 | 2.00E-06 | 0.031 | 2.00E-06 |
| Micro Chronic Infarctions in Cortex | CALM3 | Pathological AD | Astrocyte | Ast.2 | -0.021953 | 2.51E-08 | 0.001799 | 2.00E-06 | -0.13726 | 2.00E-06 | -0.01328 | 2.00E-06 | -0.1355 | 2.00E-06 |
| Micro Chronic Infarctions in Cortex | CALM3 | Pathological AD | Astrocyte | Ast.3 | 0.006513 | 0.7248505 | 0.000393 | 0.016 | 0.01472 | 0.024 | 0.02598 | 2.80E-02 | 0.0151 | 0.012 |
| Micro Chronic Infarctions in Cortex | CALM3 | Pathological AD | Astrocyte | Ast.5 | 0.02911 | 0.0178496 | 0.002484 | 2.00E-06 | 0.05597 | 2.00E-06 | 0.04243 | 2.00E-06 | 0.0585 | 2.00E-06 |
| Micro Chronic Infarctions in Cortex | CALM3 | Pathological AD | Astrocyte | Ast.10 | 0.110275 | 2.66E-06 | -0.000305 | 0.008 | 0.14372 | 2.00E-06 | -0.00215 | 8.00E-03 | 0.1423 | 2.00E-06 |
| Micro Chronic Infarctions in Cortex | CALM3 | Pathological AD | Oligodendrocytes | Oli.2 | 0.024064 | 0.0687984 | -0.000352 | 0.016 | 0.0275 | 2.00E-06 | -0.01297 | 1.60E-02 | 0.0271 | 2.00E-06 |
| Micro Chronic Infarctions in Cortex | CALM3 | Pathological AD | Oligodendrocytes | Oli.4 | -0.020698 | 0.0002835 | 0.000554 | 0.048 | -0.237 | 2.00E-06 | -0.00235 | 4.80E-02 | -0.2363 | 2.00E-06 |
| Micro Chronic Infarctions in Cortex | CALM3 | Pathological AD | Oligodendrocytes | Oli.13 | -0.00402 | 0.7758131 | 0.000397 | 0.016 | -0.09725 | 2.00E-06 | -0.00409 | 1.60E-02 | -0.0969 | 2.00E-06 |
| Micro Chronic Infarctions in Subcortex | CALM3 | Pathological AD | Astrocyte | Ast.2 | -0.021953 | 2.51E-08 | 0.003525 | 2.00E-06 | 0.01404 | 0.336 | 0.20015 | 0.232 | 0.0176 | 0.232 |
| Micro Chronic Infarctions in Subcortex | CALM3 | Pathological AD | Astrocyte | Ast.4 | -0.046379 | 2.02E-05 | 0.000348 | 0.008 | 0.02031 | 2.00E-06 | 0.01683 | 8.00E-03 | 0.0207 | 2.00E-06 |
| Micro Chronic Infarctions in Subcortex | CALM3 | Pathological AD | Astrocyte | Ast.5 | 0.02911 | 0.0178496 | 0.00234 | 2.00E-06 | 0.13371 | 2.00E-06 | 0.01716 | 2.00E-06 | 0.1363 | 2.00E-06 |
| Micro Chronic Infarctions in Subcortex | CALM3 | Pathological AD | Astrocyte | Ast.6 | -0.079942 | 9.65E-05 | 0.003468 | 2.00E-06 | 0.00346 | 0.796 | 0.49855 | 0.632 | 0.007 | 0.632 |
| Micro Chronic Infarctions in Subcortex | CALM3 | Pathological AD | Astrocyte | Ast.9 | 0.274467 | 4.65E-24 | -0.000191 | 2.00E-06 | 0.47334 | 2.00E-06 | -0.00041 | 2.00E-06 | 0.4674 | 2.00E-06 |
| Micro Chronic Infarctions in Subcortex | CALM3 | Pathological AD | Oligodendrocytes | Oli.2 | 0.024064 | 0.0687984 | -0.000314 | 0.02 | 0.02298 | 2.00E-06 | -0.01384 | 0.02 | 0.0227 | 2.00E-06 |
| Micro Chronic Infarctions in Subcortex | CALM3 | Pathological AD | Oligodendrocytes | Oli.4 | -0.020698 | 0.0002835 | -0.000656 | 2.00E-06 | 0.43277 | 2.00E-06 | -0.00152 | 2.00E-06 | 0.4314 | 2.00E-06 |
| Chronic microinfarcts (regardless of location) | CALM3 | Pathological AD | Astrocyte | Ast.2 | -0.021953 | 2.51E-08 | 0.002658 | 2.00E-06 | -0.06524 | 2.00E-06 | -0.04241 | 2.00E-06 | -0.0627 | 2.00E-06 |

| | | | | | | | | | | | | | | |
|---|---|---|---|---|---|---|---|---|---|---|---|---|---|---|
| Chronic microinfarcts (regardless of location) | CALM3 | Pathological AD | Astrocyte | Ast.4 | -0.046379 | 2.02E-05 | 0.000218 | 0.024 | 0.03248 | 2.00E-06 | 0.00667 | 2.40E-02 | 0.0327 | 2.00E-06 |
| Chronic microinfarcts (regardless of location) | CALM3 | Pathological AD | Astrocyte | Ast.5 | 0.02911 | 0.0178496 | 0.000875 | 0.044 | 0.10455 | 2.00E-06 | 0.00829 | 4.40E-02 | 0.1055 | 2.00E-06 |
| Chronic microinfarcts (regardless of location) | CALM3 | Pathological AD | Astrocyte | Ast.6 | -0.079942 | 9.65E-05 | 0.001338 | 2.00E-06 | 0.1422 | 2.00E-06 | 0.00928 | 2.00E-06 | 0.1442 | 2.00E-06 |
| Chronic microinfarcts (regardless of location) | CALM3 | Pathological AD | Astrocyte | Ast.8 | 0.068868 | 0.1961649 | 0.040424 | 2.00E-06 | -0.51395 | 2.00E-06 | -0.08345 | 2.00E-06 | -0.4844 | 2.00E-06 |
| Chronic microinfarcts (regardless of location) | CALM3 | Pathological AD | Astrocyte | Ast.10 | 0.110275 | 2.66E-06 | -0.000448 | 0.008 | 0.12106 | 2.00E-06 | -0.00374 | 8.00E-03 | 0.1198 | 2.00E-06 |
| Chronic microinfarcts (regardless of location) | CALM3 | Pathological AD | Oligodendrocytes | Oli.2 | 0.024064 | 0.0687984 | -0.000314 | 0.016 | 0.03999 | 2.00E-06 | -0.00792 | 1.60E-02 | 0.0396 | 2.00E-06 |
| Micro subacute infarctions in cortex | CALM3 | Pathological AD | Astrocyte | Ast.3 | 0.006513 | 0.7248505 | 0.00158 | 2.00E-06 | 0.01528 | 0.352 | 0.09356 | 0.316 | 0.0169 | 0.316 |
| Micro subacute infarctions in cortex | CALM3 | Pathological AD | Astrocyte | Ast.5 | 0.02911 | 0.0178496 | 0.000893 | 0.032 | -0.48609 | 2.00E-06 | -0.00185 | 3.20E-02 | -0.4834 | 2.00E-06 |
| Micro Subacute Infarctions in Subcortex | CALM3 | Pathological AD | Astrocyte | Ast.1 | 0.009976 | 0.1772914 | -0.000435 | 2.00E-06 | -0.05426 | 2.00E-06 | 0.00795 | 2.00E-06 | -0.0547 | 2.00E-06 |
| Micro Subacute Infarctions in Subcortex | CALM3 | Pathological AD | Astrocyte | Ast.3 | 0.006513 | 0.7248505 | -0.001297 | 2.00E-06 | -0.07145 | 2.00E-06 | 0.01784 | 2.00E-06 | -0.0727 | 2.00E-06 |
| Micro Subacute Infarctions in Subcortex | CALM3 | Pathological AD | Astrocyte | Ast.5 | 0.02911 | 0.0178496 | 0.005133 | 2.00E-06 | 0.03071 | 2.00E-06 | 0.14282 | 2.00E-06 | 0.0359 | 2.00E-06 |
| Micro Subacute Infarctions in Subcortex | CALM3 | Pathological AD | Oligodendrocytes | Oli.11 | 0.001636 | 0.8503092 | -0.000582 | 2.00E-06 | 0.07775 | 2.00E-06 | -0.00755 | 2.00E-06 | 0.0771 | 2.00E-06 |
| Micro subacute infarctions regardless of location | CALM3 | Pathological AD | Astrocyte | Ast.1 | 0.009976 | 0.1772914 | -0.000307 | 2.00E-06 | 0.00266 | 0.728 | -0.13062 | 0.744 | 0.0024 | 0.744 |
| Micro subacute infarctions regardless of location | CALM3 | Pathological AD | Astrocyte | Ast.4 | -0.046379 | 2.02E-05 | 0.000456 | 2.00E-06 | -0.07212 | 2.00E-06 | -0.00636 | 2.00E-06 | -0.0717 | 2.00E-06 |
| Micro subacute infarctions regardless of location | CALM3 | Pathological AD | Astrocyte | Ast.5 | 0.02911 | 0.0178496 | 0.00543 | 2.00E-06 | 0.03029 | 2.00E-06 | 0.15162 | 2.00E-06 | 0.0358 | 2.00E-06 |
| Micro subacute infarctions regardless of location | CALM3 | Pathological AD | Oligodendrocytes | Oli.11 | 0.001636 | 0.8503092 | -0.000496 | 2.00E-06 | 0.07343 | 2.00E-06 | -0.00681 | 2.00E-06 | 0.0729 | 2.00E-06 |
| Micro Infarctions in Brainstem regardless of age | CALM3 | Pathological AD | Astrocyte | Ast.1 | 0.009976 | 0.1772914 | -0.000644 | 2.00E-06 | 0.28548 | 2.00E-06 | -0.00227 | 2.00E-06 | 0.2842 | 2.00E-06 |
| Micro Infarctions in Brainstem regardless of age | CALM3 | Pathological AD | Astrocyte | Ast.3 | 0.006513 | 0.7248505 | -0.001202 | 2.00E-06 | 0.25285 | 2.00E-06 | -0.0048 | 2.00E-06 | 0.2504 | 2.00E-06 |
| Micro Infarctions in Brainstem regardless of age | CALM3 | Pathological AD | Astrocyte | Ast.4 | -0.046379 | 2.02E-05 | 0.001096 | 0.008 | 0.1811 | 2.00E-06 | 0.006 | 8.00E-03 | 0.1827 | 2.00E-06 |
| Micro Infarctions in Brainstem regardless of age | CALM3 | Pathological AD | Oligodendrocytes | Oli.2 | 0.024064 | 0.0687984 | -0.000657 | 0.016 | 0.13575 | 2.00E-06 | -0.00487 | 1.60E-02 | 0.1348 | 2.00E-06 |
| Micro Infarctions in Brainstem regardless of age | CALM3 | Pathological AD | Oligodendrocytes | Oli.7 | -0.045448 | 0.12516 | 0.001634 | 0.048 | 0.17885 | 2.00E-06 | 0.00902 | 4.80E-02 | 0.1811 | 2.00E-06 |
| Micro Infarctions in Brainstem regardless of age | CALM3 | Pathological AD | Oligodendrocytes | Oli.8 | -0.058259 | 0.0139395 | -0.001355 | 0.04 | 0.1912 | 2.00E-06 | -0.00717 | 0.04 | 0.1891 | 2.00E-06 |
| Micro Infarctions in Brainstem regardless of age | CALM3 | Pathological AD | Oligodendrocytes | Oli.11 | 0.001636 | 0.8503092 | -0.00048 | 0.004 | 0.15609 | 2.00E-06 | -0.00309 | 4.00E-03 | 0.1554 | 2.00E-06 |
| Micro subacute infarctions regardless of age | CALM3 | Pathological AD | Astrocyte | Ast.2 | -0.021953 | 2.51E-08 | 0.001963 | 2.00E-06 | -0.13253 | 2.00E-06 | -0.01503 | 2.00E-06 | -0.1306 | 2.00E-06 |
| Micro subacute infarctions regardless of age | CALM3 | Pathological AD | Astrocyte | Ast.3 | 0.006513 | 0.7248505 | 0.000402 | 0.008 | 0.0493 | 2.00E-06 | 0.00808 | 8.00E-03 | 0.0497 | 2.00E-06 |
| Micro subacute infarctions regardless of age | CALM3 | Pathological AD | Astrocyte | Ast.5 | 0.02911 | 0.0178496 | 0.001636 | 2.00E-06 | 0.10534 | 2.00E-06 | 0.01527 | 2.00E-06 | 0.1071 | 2.00E-06 |
| Micro subacute infarctions regardless of age | CALM3 | Pathological AD | Astrocyte | Ast.7 | -0.201201 | 1.70E-06 | -0.032537 | 0.02 | -0.08252 | 0.388 | 0.28048 | 0.268 | -0.116 | 0.248 |
| Micro subacute infarctions regardless of age | CALM3 | Pathological AD | Astrocyte | Ast.8 | 0.068868 | 0.1961649 | 0.047519 | 2.00E-06 | -0.53089 | 2.00E-06 | -0.09579 | 2.00E-06 | -0.4961 | 2.00E-06 |
| Micro subacute infarctions regardless of age | CALM3 | Pathological AD | Astrocyte | Ast.10 | 0.110275 | 2.66E-06 | -0.000274 | 0.012 | 0.14349 | 2.00E-06 | -0.00193 | 1.20E-02 | 0.1422 | 2.00E-06 |
| Micro subacute infarctions regardless of age | CALM3 | Pathological AD | Oligodendrocytes | Oli.2 | 0.024064 | 0.0687984 | -0.00024 | 0.02 | 0.04357 | 2.00E-06 | -0.00554 | 0.02 | 0.0433 | 2.00E-06 |
| Micro subacute infarctions regardless of age | CALM3 | Pathological AD | Oligodendrocytes | Oli.4 | -0.020698 | 0.0002835 | 0.000672 | 0.048 | -0.22551 | 2.00E-06 | -0.00299 | 4.80E-02 | -0.2247 | 2.00E-06 |
| Micro Infarctions in Subcortex regardless of age | CALM3 | Pathological AD | Astrocyte | Ast.2 | -0.021953 | 2.51E-08 | 0.00104 | 2.00E-06 | -0.34961 | 2.00E-06 | -0.00299 | 2.00E-06 | -0.3485 | 2.00E-06 |
| Micro Infarctions in Subcortex regardless of age | CALM3 | Pathological AD | Astrocyte | Ast.3 | 0.006513 | 0.7248505 | -0.000321 | 0.028 | 0.02647 | 2.00E-06 | -0.01229 | 2.80E-02 | 0.0261 | 2.00E-06 |
| Micro Infarctions in Subcortex regardless of age | CALM3 | Pathological AD | Astrocyte | Ast.4 | -0.046379 | 2.02E-05 | 0.000341 | 0.004 | -0.01099 | 0.056 | -0.03207 | 6.40E-02 | -0.0106 | 0.06 |

| | | | | | | | | | | | | | | |
|---|---|---|---|---|---|---|---|---|---|---|---|---|---|---|
| Micro Infarctions in Subcortex regardless of age | CALM3 | Pathological AD | Astrocyte | Ast.5 | 0.02911 | 0.0178496 | 0.003196 | 2.00E-06 | 0.16163 | 2.00E-06 | 0.01934 | 2.00E-06 | 0.1653 | 2.00E-06 |
| Micro Infarctions in Subcortex regardless of age | CALM3 | Pathological AD | Astrocyte | Ast.6 | -0.079942 | 9.65E-05 | 0.008165 | 2.00E-06 | -0.21427 | 2.00E-06 | -0.03914 | 2.00E-06 | -0.2086 | 2.00E-06 |
| Micro Infarctions in Subcortex regardless of age | CALM3 | Pathological AD | Astrocyte | Ast.9 | 0.274467 | 4.65E-24 | -0.003095 | 2.00E-06 | 0.29358 | 2.00E-06 | -0.01074 | 2.00E-06 | 0.2881 | 2.00E-06 |
| Micro Infarctions in Subcortex regardless of age | CALM3 | Pathological AD | Oligodendrocytes | Oli.2 | 0.024064 | 0.0687984 | -0.000284 | 0.016 | 0.02229 | 0.004 | -0.01292 | 0.02 | 0.022 | 0.004 |
| Micro Infarctions in Subcortex regardless of age | CALM3 | Pathological AD | Oligodendrocytes | Oli.11 | 0.001636 | 0.8503092 | -0.000205 | 0.016 | 0.04817 | 2.00E-06 | -0.00428 | 1.60E-02 | 0.048 | 2.00E-06 |
| Acute Infarctions in Cortex regardless of size | CALM3 | Pathological AD | Astrocyte | Ast.1 | 0.009976 | 0.1772914 | -0.000241 | 0.016 | -0.0836 | 2.00E-06 | 0.00287 | 1.60E-02 | -0.0838 | 2.00E-06 |
| Acute Infarctions in Cortex regardless of size | CALM3 | Pathological AD | Astrocyte | Ast.2 | -0.021953 | 2.51E-08 | 0.008141 | 0.016 | 0.0903 | 0.2 | 0.08189 | 0.176 | 0.0994 | 0.168 |
| Acute Infarctions in Cortex regardless of size | CALM3 | Pathological AD | Astrocyte | Ast.4 | -0.046379 | 2.02E-05 | 0.000452 | 0.04 | -0.08089 | 2.00E-06 | -0.00561 | 0.04 | -0.0805 | 2.00E-06 |
| Acute Infarctions in Cortex regardless of size | CALM3 | Pathological AD | Astrocyte | Ast.5 | 0.02911 | 0.0178496 | -0.002527 | 2.00E-06 | -0.01563 | 0.128 | 0.13932 | 8.40E-02 | -0.0181 | 0.084 |
| Acute Infarctions in Cortex regardless of size | CALM3 | Pathological AD | Astrocyte | Ast.6 | -0.079942 | 9.65E-05 | 0.00468 | 2.00E-06 | -0.32599 | 2.00E-06 | -0.0145 | 2.00E-06 | -0.3227 | 2.00E-06 |
| Acute Infarctions in Cortex regardless of size | CALM3 | Pathological AD | Oligodendrocytes | Oli.4 | -0.020698 | 0.0002835 | 0.000203 | 0.016 | -0.49094 | 2.00E-06 | -0.00041 | 1.60E-02 | -0.4895 | 2.00E-06 |
| Acute Infarctions in Cortex regardless of size | CALM3 | Pathological AD | Oligodendrocytes | Oli.11 | 0.001636 | 0.8503092 | -0.000676 | 0.004 | -0.07647 | 2.00E-06 | 0.00877 | 4.00E-03 | -0.0771 | 2.00E-06 |
| Acute Infarctions in Cortex regardless of size | CALM3 | Pathological AD | Oligodendrocytes | Oli.13 | -0.00402 | 0.7758131 | -0.000353 | 0.04 | 0.10939 | 2.00E-06 | -0.00324 | 0.04 | 0.1089 | 2.00E-06 |
| Acute Infarctions in Subcortex regardless of size | CALM3 | Pathological AD | Astrocyte | Ast.3 | 0.006513 | 0.7248505 | -0.000878 | 0.012 | -0.2145 | 2.00E-06 | 0.00408 | 1.20E-02 | -0.2153 | 2.00E-06 |
| Acute Infarctions in Subcortex regardless of size | CALM3 | Pathological AD | Astrocyte | Ast.4 | -0.046379 | 2.02E-05 | 0.000487 | 0.04 | -0.02141 | 0.104 | -0.02326 | 0.152 | -0.0209 | 0.112 |
| Acute Infarctions in Subcortex regardless of size | CALM3 | Pathological AD | Astrocyte | Ast.5 | 0.02911 | 0.0178496 | 0.003476 | 2.00E-06 | 0.06416 | 2.00E-06 | 0.05126 | 2.00E-06 | 0.0678 | 2.00E-06 |
| Acute Infarctions in Subcortex regardless of size | CALM3 | Pathological AD | Astrocyte | Ast.6 | -0.079942 | 9.65E-05 | 0.005079 | 2.00E-06 | -0.10679 | 2.00E-06 | -0.04954 | 2.00E-06 | -0.1025 | 2.00E-06 |
| Acute Infarctions regardless of size/location | CALM3 | Pathological AD | Astrocyte | Ast.1 | 0.009976 | 0.1772914 | -0.000226 | 0.008 | -0.085 | 2.00E-06 | 0.00265 | 8.00E-03 | -0.0852 | 2.00E-06 |
| Acute Infarctions regardless of size/location | CALM3 | Pathological AD | Astrocyte | Ast.2 | -0.021953 | 2.51E-08 | -0.000768 | 0.012 | -0.54519 | 2.00E-06 | 0.0014 | 1.20E-02 | -0.5485 | 2.00E-06 |
| Acute Infarctions regardless of size/location | CALM3 | Pathological AD | Astrocyte | Ast.3 | 0.006513 | 0.7248505 | -0.000547 | 0.02 | -0.00956 | 0.328 | 0.05419 | 0.324 | -0.0101 | 0.304 |
| Acute Infarctions regardless of size/location | CALM3 | Pathological AD | Astrocyte | Ast.4 | -0.046379 | 2.02E-05 | 0.000512 | 0.004 | -0.02026 | 0.04 | -0.02592 | 4.80E-02 | -0.0198 | 0.044 |
| Acute Infarctions regardless of size/location | CALM3 | Pathological AD | Astrocyte | Ast.6 | -0.079942 | 9.65E-05 | 0.00493 | 2.00E-06 | -0.16264 | 2.00E-06 | -0.03104 | 2.00E-06 | -0.1589 | 2.00E-06 |
| Acute Infarctions regardless of size/location | CALM3 | Pathological AD | Oligodendrocytes | Oli.4 | -0.020698 | 0.0002835 | 0.000294 | 0.016 | -0.48016 | 2.00E-06 | -0.00061 | 1.60E-02 | -0.4785 | 2.00E-06 |
| Acute Infarctions regardless of size/location | CALM3 | Pathological AD | Oligodendrocytes | Oli.11 | 0.001636 | 0.8503092 | -0.000429 | 0.004 | -0.06671 | 2.00E-06 | 0.00639 | 4.00E-03 | -0.0671 | 2.00E-06 |
| Acute Infarctions regardless of size/location | CALM3 | Pathological AD | Oligodendrocytes | Oli.13 | -0.00402 | 0.7758131 | -0.000448 | 0.028 | 0.06679 | 2.00E-06 | -0.00676 | 2.80E-02 | 0.0663 | 2.00E-06 |
| Chronic Infarctions in Brainstem regardless of size | CALM3 | Pathological AD | Astrocyte | Ast.2 | -0.021953 | 2.51E-08 | 0.001049 | 0.008 | 0.34527 | 2.00E-06 | 0.003 | 8.00E-03 | 0.3491 | 2.00E-06 |
| Chronic Infarctions in Brainstem regardless of size | CALM3 | Pathological AD | Astrocyte | Ast.4 | -0.046379 | 2.02E-05 | 0.001089 | 2.00E-06 | -0.03072 | 2.00E-06 | -0.03672 | 2.00E-06 | -0.0297 | 2.00E-06 |
| Chronic Infarctions in Brainstem regardless of size | CALM3 | Pathological AD | Astrocyte | Ast.5 | 0.02911 | 0.0178496 | 0.002023 | 2.00E-06 | 0.33681 | 2.00E-06 | 0.00591 | 2.00E-06 | 0.3421 | 2.00E-06 |
| Chronic Infarctions in Brainstem regardless of size | CALM3 | Pathological AD | Oligodendrocytes | Oli.2 | 0.024064 | 0.0687984 | -0.000653 | 0.04 | -0.08302 | 2.00E-06 | 0.00781 | 0.04 | -0.0836 | 2.00E-06 |
| Chronic Infarctions in Brainstem regardless of size | CALM3 | Pathological AD | Oligodendrocytes | Oli.11 | 0.001636 | 0.8503092 | 0.000377 | 0.012 | -0.09454 | 2.00E-06 | -0.004 | 1.20E-02 | -0.0942 | 2.00E-06 |
| Chronic Infarctions in Cortex regardless of size | CALM3 | Pathological AD | Astrocyte | Ast.1 | 0.009976 | 0.1772914 | 0.000269 | 0.004 | 0.08855 | 2.00E-06 | 0.00303 | 4.00E-03 | 0.0888 | 2.00E-06 |
| Chronic Infarctions in Cortex regardless of size | CALM3 | Pathological AD | Astrocyte | Ast.2 | -0.021953 | 2.51E-08 | 0.000618 | 0.032 | -0.08626 | 2.00E-06 | -0.00722 | 3.20E-02 | -0.0857 | 2.00E-06 |
| Chronic Infarctions in Cortex regardless of size | CALM3 | Pathological AD | Astrocyte | Ast.3 | 0.006513 | 0.7248505 | 0.000554 | 2.00E-06 | 0.05476 | 2.00E-06 | 0.01001 | 2.00E-06 | 0.0554 | 2.00E-06 |
| Chronic Infarctions in Cortex regardless of size | CALM3 | Pathological AD | Astrocyte | Ast.8 | 0.068868 | 0.1961649 | 0.039888 | 2.00E-06 | -0.4787 | 2.00E-06 | -0.08848 | 2.00E-06 | -0.4508 | 2.00E-06 |

| | | | | | | | | | | | | | | |
|---|---|---|---|---|---|---|---|---|---|---|---|---|---|---|
| Chronic Infarctions in Cortex regardless of size | CALM3 | Pathological AD | Astrocyte | Ast.10 | 0.110275 | 2.66E-06 | -0.000753 | 0.024 | -0.00971 | 0.304 | 0.07232 | 0.272 | -0.0104 | 0.248 |
| Chronic Infarctions in Cortex regardless of size | CALM3 | Pathological AD | Oligodendrocytes | Oli.13 | -0.00402 | 0.7758131 | 0.000535 | 0.016 | -0.05367 | 2.00E-06 | -0.01006 | 1.60E-02 | -0.0532 | 2.00E-06 |
| Chronic Infarctions in Subcortex regardless of size | CALM3 | Pathological AD | Astrocyte | Ast.1 | 0.009976 | 0.1772914 | -0.000222 | 2.00E-06 | 0.06593 | 2.00E-06 | -0.00337 | 2.00E-06 | 0.0657 | 2.00E-06 |
| Chronic Infarctions in Subcortex regardless of size | CALM3 | Pathological AD | Astrocyte | Ast.4 | -0.046379 | 2.02E-05 | -0.00016 | 0.048 | 0.10819 | 2.00E-06 | -0.00148 | 4.80E-02 | 0.108 | 2.00E-06 |
| Chronic Infarctions in Subcortex regardless of size | CALM3 | Pathological AD | Astrocyte | Ast.5 | 0.02911 | 0.0178496 | -0.001632 | 2.00E-06 | 0.13586 | 2.00E-06 | -0.01217 | 2.00E-06 | 0.1341 | 2.00E-06 |
| Chronic Infarctions in Subcortex regardless of size | CALM3 | Pathological AD | Astrocyte | Ast.7 | -0.201201 | 1.70E-06 | 0.017631 | 2.00E-06 | -0.03517 | 0.06 | -1.00187 | 0.424 | -0.0176 | 0.424 |
| Chronic Infarctions in Subcortex regardless of size | CALM3 | Pathological AD | Astrocyte | Ast.9 | 0.274467 | 4.65E-24 | -0.005395 | 2.00E-06 | 0.37096 | 2.00E-06 | -0.01499 | 2.00E-06 | 0.3598 | 2.00E-06 |
| Chronic Infarctions in Subcortex regardless of size | CALM3 | Pathological AD | Astrocyte | Ast.10 | 0.110275 | 2.66E-06 | -0.000913 | 0.012 | 0.02972 | 0.004 | -0.03188 | 1.60E-02 | 0.0286 | 0.004 |
| Chronic Infarctions in Subcortex regardless of size | CALM3 | Pathological AD | Oligodendrocytes | Oli.2 | 0.024064 | 0.0687984 | -0.000175 | 0.032 | 0.07391 | 2.00E-06 | -0.00237 | 3.20E-02 | 0.0737 | 2.00E-06 |
| Chronic infarctions regardless of size/location | CALM3 | Pathological AD | Astrocyte | Ast.1 | 0.009976 | 0.1772914 | 9.97E-05 | 0.02 | 0.12826 | 2.00E-06 | 0.00078 | 0.02 | 0.1284 | 2.00E-06 |
| Chronic infarctions regardless of size/location | CALM3 | Pathological AD | Astrocyte | Ast.2 | -0.021953 | 2.51E-08 | -0.000866 | 2.00E-06 | 0.06928 | 2.00E-06 | -0.01266 | 2.00E-06 | 0.0684 | 2.00E-06 |
| Chronic infarctions regardless of size/location | CALM3 | Pathological AD | Astrocyte | Ast.4 | -0.046379 | 2.02E-05 | -0.000592 | 2.00E-06 | 0.11896 | 2.00E-06 | -0.005 | 2.00E-06 | 0.1183 | 2.00E-06 |
| Chronic infarctions regardless of size/location | CALM3 | Pathological AD | Astrocyte | Ast.5 | 0.02911 | 0.0178496 | -0.001191 | 2.00E-06 | 0.09767 | 2.00E-06 | -0.01236 | 2.00E-06 | 0.0964 | 2.00E-06 |
| Chronic infarctions regardless of size/location | CALM3 | Pathological AD | Astrocyte | Ast.7 | -0.201201 | 1.70E-06 | 0.016836 | 2.00E-06 | -0.04637 | 0.012 | -0.56863 | 0.18 | -0.0296 | 0.18 |
| Chronic infarctions regardless of size/location | CALM3 | Pathological AD | Astrocyte | Ast.8 | 0.068868 | 0.1961649 | 0.012234 | 2.00E-06 | -0.10312 | 2.00E-06 | -0.1312 | 2.00E-06 | -0.0932 | 2.00E-06 |
| Chronic infarctions regardless of size/location | CALM3 | Pathological AD | Astrocyte | Ast.10 | 0.110275 | 2.66E-06 | -0.000571 | 0.024 | 0.05338 | 2.00E-06 | -0.01086 | 2.40E-02 | 0.0526 | 2.00E-06 |
| Chronic infarctions regardless of size/location | CALM3 | Pathological AD | Oligodendrocytes | Oli.7 | -0.045448 | 0.12516 | -0.000978 | 0.04 | 0.09926 | 2.00E-06 | -0.00996 | 0.04 | 0.0982 | 2.00E-06 |
| Subacute Infarctions in Brainstem regardless of si[illegible] | CALM3 | Pathological AD | Astrocyte | Ast.3 | 0.006513 | 0.7248505 | -0.001396 | 2.00E-06 | -0.03769 | 0.02 | 0.03576 | 1.60E-02 | -0.039 | 0.016 |
| Subacute Infarctions in Brainstem regardless of si[illegible] | CALM3 | Pathological AD | Astrocyte | Ast.4 | -0.046379 | 2.02E-05 | 0.001064 | 0.004 | 0.08842 | 2.00E-06 | 0.01187 | 4.00E-03 | 0.0896 | 2.00E-06 |
| Subacute Infarctions in Cortex regardless of size | CALM3 | Pathological AD | Astrocyte | Ast.1 | 0.009976 | 0.1772914 | 0.000274 | 0.008 | -0.0709 | 2.00E-06 | -0.00388 | 8.00E-03 | -0.0706 | 2.00E-06 |
| Subacute Infarctions in Cortex regardless of size | CALM3 | Pathological AD | Astrocyte | Ast.2 | -0.021953 | 2.51E-08 | 0.000639 | 0.008 | 0.36251 | 2.00E-06 | 0.00175 | 8.00E-03 | 0.365 | 2.00E-06 |
| Subacute Infarctions in Cortex regardless of size | CALM3 | Pathological AD | Astrocyte | Ast.3 | 0.006513 | 0.7248505 | 0.000724 | 2.00E-06 | 0.0415 | 2.00E-06 | 0.01713 | 2.00E-06 | 0.0423 | 2.00E-06 |
| Subacute Infarctions in Subcortex regardless of si[illegible] | CALM3 | Pathological AD | Astrocyte | Ast.2 | -0.021953 | 2.51E-08 | 0.001267 | 2.00E-06 | -0.03603 | 2.00E-06 | -0.03643 | 2.00E-06 | -0.0348 | 2.00E-06 |
| Subacute Infarctions in Subcortex regardless of si[illegible] | CALM3 | Pathological AD | Astrocyte | Ast.4 | -0.046379 | 2.02E-05 | -0.001002 | 0.004 | -0.04495 | 2.00E-06 | 0.02182 | 4.00E-03 | -0.0459 | 2.00E-06 |
| Subacute Infarctions in Subcortex regardless of si[illegible] | CALM3 | Pathological AD | Astrocyte | Ast.5 | 0.02911 | 0.0178496 | 0.002176 | 2.00E-06 | 0.08396 | 2.00E-06 | 0.02522 | 2.00E-06 | 0.0863 | 2.00E-06 |
| Subacute Infarctions in Subcortex regardless of si[illegible] | CALM3 | Pathological AD | Astrocyte | Ast.6 | -0.079942 | 9.65E-05 | 0.002897 | 0.012 | -0.40697 | 2.00E-06 | -0.00716 | 1.20E-02 | -0.4048 | 2.00E-06 |
| Subacute Infarctions in Subcortex regardless of si[illegible] | CALM3 | Pathological AD | Oligodendrocytes | Oli.2 | 0.024064 | 0.0687984 | 0.0003 | 0.016 | -0.04882 | 2.00E-06 | -0.00617 | 1.60E-02 | -0.0485 | 2.00E-06 |
| Subacute Infarctions in Subcortex regardless of si[illegible] | CALM3 | Pathological AD | Oligodendrocytes | Oli.11 | 0.001636 | 0.8503092 | -0.000295 | 2.00E-06 | 0.04462 | 2.00E-06 | -0.00666 | 2.00E-06 | 0.0443 | 2.00E-06 |
| Subacute Infarctions regardless of size/location | CALM3 | Pathological AD | Astrocyte | Ast.2 | -0.021953 | 2.51E-08 | 0.001618 | 2.00E-06 | -0.01395 | 0.088 | -0.13109 | 0.128 | -0.0123 | 0.128 |
| Subacute Infarctions regardless of size/location | CALM3 | Pathological AD | Astrocyte | Ast.3 | 0.006513 | 0.7248505 | 0.000289 | 0.024 | 0.02199 | 2.00E-06 | 0.01296 | 2.40E-02 | 0.0223 | 2.00E-06 |
| Subacute Infarctions regardless of size/location | CALM3 | Pathological AD | Astrocyte | Ast.4 | -0.046379 | 2.02E-05 | -0.000556 | 2.00E-06 | -0.00087 | 0.864 | 0.38952 | 0.816 | -0.0014 | 0.816 |
| Subacute Infarctions regardless of size/location | CALM3 | Pathological AD | Oligodendrocytes | Oli.11 | 0.001636 | 0.8503092 | -0.000272 | 2.00E-06 | 0.05367 | 2.00E-06 | -0.00509 | 2.00E-06 | 0.0534 | 2.00E-06 |
| Infarctions in Brainstem regardless of size/age | CALM3 | Pathological AD | Astrocyte | Ast.2 | -0.021953 | 2.51E-08 | 0.001106 | 0.008 | 0.34317 | 2.00E-06 | 0.00319 | 8.00E-03 | 0.3471 | 2.00E-06 |
| Infarctions in Brainstem regardless of size/age | CALM3 | Pathological AD | Astrocyte | Ast.3 | 0.006513 | 0.7248505 | -0.000424 | 0.048 | -0.05888 | 2.00E-06 | 0.00715 | 4.80E-02 | -0.0593 | 2.00E-06 |

| | | | | | | | | | | | | | | |
|---|---|---|---|---|---|---|---|---|---|---|---|---|---|---|
| Infarctions in Brainstem regardless of size/age | CALM3 | Pathological AD | Astrocyte | Ast.4 | -0.046379 | 2.02E-05 | 0.00114 | 2.00E-06 | -0.00748 | 0.416 | -0.17959 | 0.504 | -0.0063 | 0.504 |
| Infarctions in Brainstem regardless of size/age | CALM3 | Pathological AD | Astrocyte | Ast.5 | 0.02911 | 0.0178496 | 0.002452 | 2.00E-06 | 0.28634 | 2.00E-06 | 0.00843 | 2.00E-06 | 0.2908 | 2.00E-06 |
| Infarctions in Brainstem regardless of size/age | CALM3 | Pathological AD | Astrocyte | Ast.6 | -0.079942 | 9.65E-05 | -0.002373 | 0.032 | -0.49614 | 2.00E-06 | 0.00476 | 3.20E-02 | -0.4986 | 2.00E-06 |
| Infarctions in Brainstem regardless of size/age | CALM3 | Pathological AD | Oligodendrocytes | Oli.11 | 0.001636 | 0.8503092 | 0.000294 | 0.032 | -0.06823 | 2.00E-06 | -0.00433 | 3.20E-02 | -0.068 | 2.00E-06 |
| Infarctions in Cortex regardless of size/age | CALM3 | Pathological AD | Astrocyte | Ast.1 | 0.009976 | 0.1772914 | 0.00025 | 0.004 | 0.08183 | 2.00E-06 | 0.00304 | 4.00E-03 | 0.0821 | 2.00E-06 |
| Infarctions in Cortex regardless of size/age | CALM3 | Pathological AD | Astrocyte | Ast.2 | -0.021953 | 2.51E-08 | 0.001593 | 2.00E-06 | -0.01158 | 0.188 | -0.15937 | 0.264 | -0.01 | 0.264 |
| Infarctions in Cortex regardless of size/age | CALM3 | Pathological AD | Astrocyte | Ast.3 | 0.006513 | 0.7248505 | 0.000365 | 2.00E-06 | 0.05058 | 2.00E-06 | 0.00717 | 2.00E-06 | 0.051 | 2.00E-06 |
| Infarctions in Cortex regardless of size/age | CALM3 | Pathological AD | Astrocyte | Ast.6 | -0.079942 | 9.65E-05 | 0.002141 | 0.004 | -0.12358 | 2.00E-06 | -0.01757 | 4.00E-03 | -0.1219 | 2.00E-06 |
| Infarctions in Cortex regardless of size/age | CALM3 | Pathological AD | Astrocyte | Ast.8 | 0.068868 | 0.1961649 | 0.047864 | 2.00E-06 | -0.49948 | 2.00E-06 | -0.10266 | 2.00E-06 | -0.4662 | 2.00E-06 |
| Infarctions in Cortex regardless of size/age | CALM3 | Pathological AD | Astrocyte | Ast.10 | 0.110275 | 2.66E-06 | -0.000787 | 0.024 | -0.01475 | 0.1 | 0.05086 | 0.112 | -0.0155 | 0.088 |
| Infarctions in Cortex regardless of size/age | CALM3 | Pathological AD | Oligodendrocytes | Oli.13 | -0.00402 | 0.7758131 | 0.000345 | 0.032 | -0.02343 | 2.00E-06 | -0.01492 | 3.20E-02 | -0.0231 | 2.00E-06 |
| Infarctions in Subcortex regardless of size/age | CALM3 | Pathological AD | Astrocyte | Ast.2 | -0.021953 | 2.51E-08 | -0.001117 | 2.00E-06 | -0.08579 | 2.00E-06 | 0.01286 | 2.00E-06 | -0.0868 | 2.00E-06 |
| Infarctions in Subcortex regardless of size/age | CALM3 | Pathological AD | Astrocyte | Ast.4 | -0.046379 | 2.02E-05 | -0.000355 | 2.00E-06 | 0.05784 | 2.00E-06 | -0.00618 | 2.00E-06 | 0.0575 | 2.00E-06 |
| Infarctions in Subcortex regardless of size/age | CALM3 | Pathological AD | Astrocyte | Ast.5 | 0.02911 | 0.0178496 | 0.000886 | 0.012 | 0.09734 | 2.00E-06 | 0.00901 | 1.20E-02 | 0.0983 | 2.00E-06 |
| Infarctions in Subcortex regardless of size/age | CALM3 | Pathological AD | Astrocyte | Ast.6 | -0.079942 | 9.65E-05 | 0.00335 | 2.00E-06 | -0.21972 | 2.00E-06 | -0.01539 | 2.00E-06 | -0.2177 | 2.00E-06 |
| Infarctions in Subcortex regardless of size/age | CALM3 | Pathological AD | Astrocyte | Ast.7 | -0.201201 | 1.70E-06 | 0.017409 | 2.00E-06 | -0.04704 | 0.02 | -0.58603 | 0.148 | -0.0297 | 0.148 |
| Infarctions in Subcortex regardless of size/age | CALM3 | Pathological AD | Astrocyte | Ast.9 | 0.274467 | 4.65E-24 | -0.005788 | 2.00E-06 | 0.37087 | 2.00E-06 | -0.01612 | 2.00E-06 | 0.359 | 2.00E-06 |
| Gross Acute Infarctions in Cortex | CALM3 | Amyloid | Astrocyte | Ast.2 | -0.021953 | 2.51E-08 | 0.32489 | 0.028 | 0.9593 | 0.172 | 0.25299 | 7.60E-02 | 1.2842 | 0.064 |
| Gross Acute Infarctions in Cortex | CALM3 | Amyloid | Astrocyte | Ast.5 | 0.02911 | 0.0178496 | -0.017596 | 0.012 | 1.47573 | 2.00E-06 | -0.01207 | 1.20E-02 | 1.4581 | 2.00E-06 |
| Gross Acute Infarctions in Cortex | CALM3 | Amyloid | Astrocyte | Ast.6 | -0.079942 | 9.65E-05 | 0.010756 | 0.02 | -3.67882 | 2.00E-06 | -0.00293 | 0.02 | -3.6681 | 2.00E-06 |
| Gross Acute Infarctions in Cortex | CALM3 | Amyloid | Oligodendrocytes | Oli.3 | -0.032296 | 0.1738721 | -0.028371 | 0.024 | -1.20388 | 2.00E-06 | 0.02302 | 2.40E-02 | -1.2322 | 2.00E-06 |
| Gross Acute Infarctions in Cortex | CALM3 | Amyloid | Oligodendrocytes | Oli.4 | -0.020698 | 0.0002835 | 0.022849 | 2.00E-06 | -3.77474 | 2.00E-06 | -0.00609 | 2.00E-06 | -3.7519 | 2.00E-06 |
| Gross Acute Infarctions in Cortex | CALM3 | Amyloid | Oligodendrocytes | Oli.8 | -0.058259 | 0.0139395 | 0.01388 | 0.02 | -0.73534 | 2.00E-06 | -0.01924 | 0.02 | -0.7215 | 2.00E-06 |
| Gross Acute Infarctions in Cortex | CALM3 | Amyloid | Oligodendrocytes | Oli.10 | 0.004192 | 0.4764373 | 0.005709 | 0.016 | -1.15897 | 2.00E-06 | -0.00495 | 1.60E-02 | -1.1533 | 2.00E-06 |
| Gross Acute Infarctions in Cortex | CALM3 | Amyloid | Oligodendrocytes | Oli.11 | 0.001636 | 0.8503092 | -0.004925 | 0.004 | -0.62164 | 2.00E-06 | 0.00786 | 4.00E-03 | -0.6266 | 2.00E-06 |
| Gross Acute Infarctions in Cortex | CALM3 | Tau | Astrocyte | Ast.2 | -0.021953 | 2.51E-08 | -0.235209 | 0.028 | -0.69119 | 0.22 | 0.2539 | 0.116 | -0.9264 | 0.096 |
| Gross Acute Infarctions in Cortex | CALM3 | Tau | Astrocyte | Ast.5 | 0.02911 | 0.0178496 | -0.034749 | 0.012 | 4.15663 | 2.00E-06 | -0.00843 | 1.20E-02 | 4.1219 | 2.00E-06 |
| Gross Acute Infarctions in Cortex | CALM3 | Tau | Oligodendrocytes | Oli.3 | -0.032296 | 0.1738721 | -0.031327 | 0.032 | -1.20167 | 2.00E-06 | 0.02541 | 3.20E-02 | -1.233 | 2.00E-06 |
| Gross Acute Infarctions in Cortex | CALM3 | Tau | Oligodendrocytes | Oli.8 | -0.058259 | 0.0139395 | 0.013406 | 0.024 | -0.95579 | 2.00E-06 | -0.01423 | 2.40E-02 | -0.9424 | 2.00E-06 |
| Gross Acute Infarctions in Cortex | CALM3 | Tau | Oligodendrocytes | Oli.11 | 0.001636 | 0.8503092 | -0.006309 | 0.004 | -1.67076 | 2.00E-06 | 0.00376 | 4.00E-03 | -1.6771 | 2.00E-06 |
| Gross Acute Infarctions any location | CALM3 | Amyloid | Astrocyte | Ast.2 | -0.021953 | 2.51E-08 | 0.32489 | 0.028 | 0.9593 | 0.172 | 0.25299 | 7.60E-02 | 1.2842 | 0.064 |
| Gross Acute Infarctions any location | CALM3 | Amyloid | Astrocyte | Ast.6 | -0.079942 | 9.65E-05 | 0.010774 | 0.024 | -3.61434 | 2.00E-06 | -0.00299 | 2.40E-02 | -3.6036 | 2.00E-06 |
| Gross Acute Infarctions any location | CALM3 | Amyloid | Oligodendrocytes | Oli.4 | -0.020698 | 0.0002835 | 0.024107 | 2.00E-06 | -3.74431 | 2.00E-06 | -0.00648 | 2.00E-06 | -3.7202 | 2.00E-06 |
| Gross Acute Infarctions any location | CALM3 | Amyloid | Oligodendrocytes | Oli.8 | -0.058259 | 0.0139395 | 0.013357 | 0.004 | -0.53258 | 2.00E-06 | -0.02572 | 4.00E-03 | -0.5192 | 2.00E-06 |

| | | | | | | | | | | | | | | |
|---|---|---|---|---|---|---|---|---|---|---|---|---|---|---|
| Gross Acute Infarctions any location | CALM3 | Amyloid | Oligodendrocytes | Oli.10 | 0.004192 | 0.4764373 | 0.005859 | 0.016 | -1.02262 | 2.00E-06 | -0.00576 | 1.60E-02 | -1.0168 | 2.00E-06 |
| Gross Acute Infarctions any location | CALM3 | Amyloid | Oligodendrocytes | Oli.11 | 0.001636 | 0.8503092 | -0.004763 | 2.00E-06 | -0.84701 | 2.00E-06 | 0.00559 | 2.00E-06 | -0.8518 | 2.00E-06 |
| Gross Acute Infarctions any location | CALM3 | Tau | Astrocyte | Ast.2 | -0.021953 | 2.51E-08 | -0.235209 | 0.028 | -0.69119 | 0.22 | 0.2539 | 0.116 | -0.9264 | 0.096 |
| Gross Acute Infarctions any location | CALM3 | Tau | Oligodendrocytes | Oli.1 | -0.029595 | 0.0716711 | 0.01514 | 0.04 | -0.85147 | 0.004 | -0.0181 | 4.80E-02 | -0.8363 | 0.008 |
| Gross Acute Infarctions any location | CALM3 | Tau | Oligodendrocytes | Oli.8 | -0.058259 | 0.0139395 | 0.013072 | 0.008 | -1.19344 | 2.00E-06 | -0.01107 | 8.00E-03 | -1.1804 | 2.00E-06 |
| Gross Acute Infarctions any location | CALM3 | Tau | Oligodendrocytes | Oli.11 | 0.001636 | 0.8503092 | -0.00611 | 2.00E-06 | -1.70439 | 2.00E-06 | 0.00357 | 2.00E-06 | -1.7105 | 2.00E-06 |
| Gross Chronic Infarctions in Brainstem | CALM3 | Amyloid | Astrocyte | Ast.1 | 0.009976 | 0.1772914 | 0.025059 | 2.00E-06 | 0.63894 | 2.00E-06 | 0.03774 | 2.00E-06 | 0.664 | 2.00E-06 |
| Gross Chronic Infarctions in Brainstem | CALM3 | Amyloid | Astrocyte | Ast.2 | -0.021953 | 2.51E-08 | 0.143561 | 2.00E-06 | 5.47502 | 2.00E-06 | 0.02555 | 2.00E-06 | 5.6186 | 2.00E-06 |
| Gross Chronic Infarctions in Brainstem | CALM3 | Amyloid | Astrocyte | Ast.3 | 0.006513 | 0.7248505 | 0.024727 | 2.00E-06 | -0.93898 | 2.00E-06 | -0.02705 | 2.00E-06 | -0.9142 | 2.00E-06 |
| Gross Chronic Infarctions in Brainstem | CALM3 | Amyloid | Astrocyte | Ast.5 | 0.02911 | 0.0178496 | 0.037451 | 2.00E-06 | -0.00227 | 0.976 | 1.06458 | 0.828 | 0.0352 | 0.828 |
| Gross Chronic Infarctions in Brainstem | CALM3 | Amyloid | Oligodendrocytes | Oli.4 | -0.020698 | 0.0002835 | 0.045552 | 0.004 | 3.96966 | 2.00E-06 | 0.01134 | 4.00E-03 | 4.0152 | 2.00E-06 |
| Gross Chronic Infarctions in Brainstem | CALM3 | Amyloid | Oligodendrocytes | Oli.11 | 0.001636 | 0.8503092 | 0.008245 | 2.00E-06 | -0.86708 | 2.00E-06 | -0.0096 | 2.00E-06 | -0.8588 | 2.00E-06 |
| Gross Chronic Infarctions in Brainstem | CALM3 | Tau | Astrocyte | Ast.1 | 0.009976 | 0.1772914 | 0.033968 | 2.00E-06 | -1.49106 | 2.00E-06 | -0.02331 | 2.00E-06 | -1.4571 | 2.00E-06 |
| Gross Chronic Infarctions in Brainstem | CALM3 | Tau | Astrocyte | Ast.2 | -0.021953 | 2.51E-08 | -0.1225 | 2.00E-06 | 0.10239 | 0.296 | 6.09198 | 0.74 | -0.0201 | 0.74 |
| Gross Chronic Infarctions in Brainstem | CALM3 | Tau | Astrocyte | Ast.3 | 0.006513 | 0.7248505 | 0.040948 | 2.00E-06 | -2.04431 | 2.00E-06 | -0.02044 | 2.00E-06 | -2.0034 | 2.00E-06 |
| Gross Chronic Infarctions in Brainstem | CALM3 | Tau | Astrocyte | Ast.5 | 0.02911 | 0.0178496 | 0.072197 | 2.00E-06 | 1.70087 | 2.00E-06 | 0.04072 | 2.00E-06 | 1.7731 | 2.00E-06 |
| Gross Chronic Infarctions in Brainstem | CALM3 | Tau | Oligodendrocytes | Oli.11 | 0.001636 | 0.8503092 | 0.008527 | 0.004 | 2.84052 | 2.00E-06 | 0.00299 | 4.00E-03 | 2.849 | 2.00E-06 |
| Gross chronic infarctions in cortex | CALM3 | Amyloid | Astrocyte | Ast.5 | 0.02911 | 0.0178496 | -0.012163 | 0.008 | 1.85634 | 2.00E-06 | -0.0066 | 8.00E-03 | 1.8442 | 2.00E-06 |
| Gross chronic infarctions in cortex | CALM3 | Amyloid | Oligodendrocytes | Oli.4 | -0.020698 | 0.0002835 | -0.010057 | 2.00E-06 | 3.42917 | 2.00E-06 | -0.00294 | 2.00E-06 | 3.4191 | 2.00E-06 |
| Gross chronic infarctions in cortex | CALM3 | Amyloid | Oligodendrocytes | Oli.8 | -0.058259 | 0.0139395 | -0.007675 | 0.036 | 0.30639 | 2.00E-06 | -0.0257 | 3.60E-02 | 0.2987 | 2.00E-06 |
| Gross chronic infarctions in cortex | CALM3 | Amyloid | Oligodendrocytes | Oli.9 | -0.051595 | 0.0102126 | -0.010782 | 0.024 | 0.13182 | 0.26 | -0.08908 | 0.32 | 0.121 | 0.304 |
| Gross chronic infarctions in cortex | CALM3 | Amyloid | Oligodendrocytes | Oli.10 | 0.004192 | 0.4764373 | 0.00154 | 0.048 | 0.93147 | 2.00E-06 | 0.00165 | 4.80E-02 | 0.933 | 2.00E-06 |
| Gross chronic infarctions in cortex | CALM3 | Amyloid | Oligodendrocytes | Oli.11 | 0.001636 | 0.8503092 | -0.001974 | 0.016 | -0.07028 | 0.12 | 0.02732 | 0.128 | -0.0723 | 0.112 |
| Gross chronic infarctions in cortex | CALM3 | Amyloid | Oligodendrocytes | Oli.13 | -0.00402 | 0.7758131 | 0.004661 | 0.028 | -0.15578 | 0.068 | -0.03085 | 0.112 | -0.1511 | 0.084 |
| Gross chronic infarctions in cortex | CALM3 | Tau | Astrocyte | Ast.5 | 0.02911 | 0.0178496 | -0.023488 | 0.008 | 2.90607 | 2.00E-06 | -0.00815 | 8.00E-03 | 2.8826 | 2.00E-06 |
| Gross chronic infarctions in cortex | CALM3 | Tau | Oligodendrocytes | Oli.8 | -0.058259 | 0.0139395 | -0.007217 | 0.04 | -0.30004 | 0.036 | 0.02349 | 7.20E-02 | -0.3073 | 0.032 |
| Gross chronic infarctions in cortex | CALM3 | Tau | Oligodendrocytes | Oli.11 | 0.001636 | 0.8503092 | -0.00258 | 0.016 | -0.07854 | 0.2 | 0.03181 | 0.2 | -0.0811 | 0.184 |
| Gross chronic infarctions in subcortex | CALM3 | Amyloid | Astrocyte | Ast.1 | 0.009976 | 0.1772914 | -0.008188 | 2.00E-06 | 0.23237 | 2.00E-06 | -0.03653 | 2.00E-06 | 0.2242 | 2.00E-06 |
| Gross chronic infarctions in subcortex | CALM3 | Amyloid | Astrocyte | Ast.2 | -0.021953 | 2.51E-08 | -0.038217 | 2.00E-06 | 1.24586 | 2.00E-06 | -0.03165 | 2.00E-06 | 1.2076 | 2.00E-06 |
| Gross chronic infarctions in subcortex | CALM3 | Amyloid | Astrocyte | Ast.5 | 0.02911 | 0.0178496 | -0.045174 | 2.00E-06 | 1.21682 | 2.00E-06 | -0.03856 | 2.00E-06 | 1.1716 | 2.00E-06 |
| Gross chronic infarctions in subcortex | CALM3 | Amyloid | Astrocyte | Ast.7 | -0.201201 | 1.70E-06 | 0.037202 | 0.036 | -1.503 | 2.00E-06 | -0.02538 | 3.60E-02 | -1.4658 | 2.00E-06 |
| Gross chronic infarctions in subcortex | CALM3 | Amyloid | Astrocyte | Ast.9 | 0.274467 | 4.65E-24 | -0.043789 | 0.028 | 0.16973 | 0.316 | -0.3477 | 0.432 | 0.1259 | 0.404 |
| Gross chronic infarctions in subcortex | CALM3 | Amyloid | Oligodendrocytes | Oli.2 | 0.024064 | 0.0687984 | -0.002121 | 0.02 | 0.33133 | 2.00E-06 | -0.00644 | 0.02 | 0.3292 | 2.00E-06 |
| Gross chronic infarctions in subcortex | CALM3 | Amyloid | Oligodendrocytes | Oli.8 | -0.058259 | 0.0139395 | 0.005758 | 0.036 | 0.45305 | 2.00E-06 | 0.01255 | 3.60E-02 | 0.4588 | 2.00E-06 |

| | | | | | | | | | | | | | | |
|---|---|---|---|---|---|---|---|---|---|---|---|---|---|---|
| Gross chronic infarctions in subcortex | CALM3 | Amyloid | Oligodendrocytes | Oli.10 | 0.004192 | 0.4764373 | -0.001612 | 0.016 | 0.75629 | 2.00E-06 | -0.00214 | 1.60E-02 | 0.7547 | 2.00E-06 |
| Gross chronic infarctions in subcortex | CALM3 | Amyloid | Oligodendrocytes | Oli.12 | -0.013786 | 0.2452934 | -0.005922 | 2.00E-06 | 0.26921 | 2.00E-06 | -0.02249 | 2.00E-06 | 0.2633 | 2.00E-06 |
| Gross chronic infarctions in subcortex | CALM3 | Tau | Astrocyte | Ast.1 | 0.009976 | 0.1772914 | -0.010702 | 2.00E-06 | 0.67151 | 2.00E-06 | -0.0162 | 2.00E-06 | 0.6608 | 2.00E-06 |
| Gross chronic infarctions in subcortex | CALM3 | Tau | Astrocyte | Ast.2 | -0.021953 | 2.51E-08 | 0.025819 | 2.00E-06 | 0.39109 | 2.00E-06 | 0.06193 | 2.00E-06 | 0.4169 | 2.00E-06 |
| Gross chronic infarctions in subcortex | CALM3 | Tau | Astrocyte | Ast.5 | 0.02911 | 0.0178496 | -0.085379 | 2.00E-06 | 1.97033 | 2.00E-06 | -0.0453 | 2.00E-06 | 1.8849 | 2.00E-06 |
| Gross chronic infarctions in subcortex | CALM3 | Tau | Astrocyte | Ast.10 | 0.110275 | 2.66E-06 | -0.053743 | 2.00E-06 | 7.43122 | 2.00E-06 | -0.00728 | 2.00E-06 | 7.3775 | 2.00E-06 |
| Gross chronic infarctions in subcortex | CALM3 | Tau | Oligodendrocytes | Oli.8 | -0.058259 | 0.0139395 | 0.005434 | 0.04 | 0.80824 | 2.00E-06 | 0.00668 | 0.04 | 0.8137 | 2.00E-06 |
| Gross chronic infarctions regardless of location | CALM3 | Amyloid | Astrocyte | Ast.2 | -0.021953 | 2.51E-08 | -0.049323 | 2.00E-06 | 0.83548 | 2.00E-06 | -0.06274 | 2.00E-06 | 0.7862 | 2.00E-06 |
| Gross chronic infarctions regardless of location | CALM3 | Amyloid | Astrocyte | Ast.5 | 0.02911 | 0.0178496 | -0.037425 | 2.00E-06 | 0.83039 | 2.00E-06 | -0.0472 | 2.00E-06 | 0.793 | 2.00E-06 |
| Gross chronic infarctions regardless of location | CALM3 | Amyloid | Astrocyte | Ast.6 | -0.079942 | 9.65E-05 | -0.00699 | 0.044 | -1.25339 | 2.00E-06 | 0.00555 | 4.40E-02 | -1.2604 | 2.00E-06 |
| Gross chronic infarctions regardless of location | CALM3 | Amyloid | Astrocyte | Ast.7 | -0.201201 | 1.70E-06 | 0.036485 | 0.024 | -1.69898 | 2.00E-06 | -0.02195 | 2.40E-02 | -1.6625 | 2.00E-06 |
| Gross chronic infarctions regardless of location | CALM3 | Amyloid | Astrocyte | Ast.9 | 0.274467 | 4.65E-24 | -0.041057 | 0.028 | 0.02798 | 0.8 | 3.14014 | 0.992 | -0.0131 | 0.988 |
| Gross chronic infarctions regardless of location | CALM3 | Amyloid | Oligodendrocytes | Oli.3 | -0.032296 | 0.1738721 | 0.011579 | 0.004 | 0.12527 | 0.244 | 0.08461 | 0.204 | 0.1369 | 0.2 |
| Gross chronic infarctions regardless of location | CALM3 | Amyloid | Oligodendrocytes | Oli.4 | -0.020698 | 0.0002835 | -0.00474 | 2.00E-06 | 1.69783 | 2.00E-06 | -0.0028 | 2.00E-06 | 1.6931 | 2.00E-06 |
| Gross chronic infarctions regardless of location | CALM3 | Amyloid | Oligodendrocytes | Oli.10 | 0.004192 | 0.4764373 | -0.002406 | 0.016 | 0.26293 | 2.00E-06 | -0.00923 | 1.60E-02 | 0.2605 | 2.00E-06 |
| Gross chronic infarctions regardless of location | CALM3 | Amyloid | Oligodendrocytes | Oli.13 | -0.00402 | 0.7758131 | 0.003346 | 0.04 | 0.09852 | 0.164 | 0.03285 | 0.168 | 0.1019 | 0.144 |
| Gross chronic infarctions regardless of location | CALM3 | Tau | Astrocyte | Ast.2 | -0.021953 | 2.51E-08 | 0.025121 | 2.00E-06 | 3.43309 | 2.00E-06 | 0.00726 | 2.00E-06 | 3.4582 | 2.00E-06 |
| Gross chronic infarctions regardless of location | CALM3 | Tau | Astrocyte | Ast.5 | 0.02911 | 0.0178496 | -0.072781 | 2.00E-06 | 1.57553 | 2.00E-06 | -0.04843 | 2.00E-06 | 1.5027 | 2.00E-06 |
| Gross chronic infarctions regardless of location | CALM3 | Tau | Astrocyte | Ast.10 | 0.110275 | 2.66E-06 | -0.021068 | 0.016 | 5.75997 | 2.00E-06 | -0.00367 | 1.60E-02 | 5.7389 | 2.00E-06 |
| Gross chronic infarctions regardless of location | CALM3 | Tau | Oligodendrocytes | Oli.3 | -0.032296 | 0.1738721 | 0.011387 | 0.032 | 1.42084 | 2.00E-06 | 0.00795 | 3.20E-02 | 1.4322 | 2.00E-06 |
| Gross chronic infarctions regardless of location | CALM3 | Tau | Oligodendrocytes | Oli.10 | 0.004192 | 0.4764373 | -0.004085 | 0.024 | 1.42613 | 2.00E-06 | -0.00287 | 2.40E-02 | 1.422 | 2.00E-06 |
| Gross subacute infarctions in cortex | CALM3 | Amyloid | Astrocyte | Ast.1 | 0.009976 | 0.1772914 | 0.006522 | 0.008 | 1.09127 | 2.00E-06 | 0.00594 | 8.00E-03 | 1.0978 | 2.00E-06 |
| Gross subacute infarctions in cortex | CALM3 | Amyloid | Astrocyte | Ast.2 | -0.021953 | 2.51E-08 | 0.105322 | 2.00E-06 | 5.04218 | 2.00E-06 | 0.02046 | 2.00E-06 | 5.1475 | 2.00E-06 |
| Gross subacute infarctions in cortex | CALM3 | Amyloid | Astrocyte | Ast.5 | 0.02911 | 0.0178496 | -0.018228 | 0.004 | 1.50088 | 2.00E-06 | -0.01229 | 4.00E-03 | 1.4827 | 2.00E-06 |
| Gross subacute infarctions in cortex | CALM3 | Amyloid | Oligodendrocytes | Oli.10 | 0.004192 | 0.4764373 | 0.001616 | 0.028 | 0.33806 | 2.00E-06 | 0.00476 | 2.80E-02 | 0.3397 | 2.00E-06 |
| Gross subacute infarctions in cortex | CALM3 | Tau | Astrocyte | Ast.1 | 0.009976 | 0.1772914 | 0.00846 | 0.008 | 0.58018 | 2.00E-06 | 0.01437 | 8.00E-03 | 0.5886 | 2.00E-06 |
| Gross subacute infarctions in cortex | CALM3 | Tau | Astrocyte | Ast.2 | -0.021953 | 2.51E-08 | -0.101281 | 2.00E-06 | 3.20485 | 2.00E-06 | -0.03263 | 2.00E-06 | 3.1036 | 2.00E-06 |
| Gross subacute infarctions in cortex | CALM3 | Tau | Astrocyte | Ast.5 | 0.02911 | 0.0178496 | -0.034218 | 0.004 | -0.1394 | 0.068 | 0.19709 | 2.40E-02 | -0.1736 | 0.02 |
| Gross Subacute Infarctions in Subcortex | CALM3 | Amyloid | Astrocyte | Ast.1 | 0.009976 | 0.1772914 | 0.006604 | 0.02 | 0.99882 | 2.00E-06 | 0.00657 | 0.02 | 1.0054 | 2.00E-06 |
| Gross Subacute Infarctions in Subcortex | CALM3 | Amyloid | Astrocyte | Ast.2 | -0.021953 | 2.51E-08 | 0.036379 | 2.00E-06 | 5.03771 | 2.00E-06 | 0.00717 | 2.00E-06 | 5.0741 | 2.00E-06 |
| Gross Subacute Infarctions in Subcortex | CALM3 | Amyloid | Astrocyte | Ast.3 | 0.006513 | 0.7248505 | 0.014377 | 2.00E-06 | 0.88493 | 2.00E-06 | 0.01599 | 2.00E-06 | 0.8993 | 2.00E-06 |
| Gross Subacute Infarctions in Subcortex | CALM3 | Amyloid | Oligodendrocytes | Oli.2 | 0.024064 | 0.0687984 | 0.005642 | 0.004 | 1.10338 | 2.00E-06 | 0.00509 | 4.00E-03 | 1.109 | 2.00E-06 |
| Gross Subacute Infarctions in Subcortex | CALM3 | Amyloid | Oligodendrocytes | Oli.3 | -0.032296 | 0.1738721 | 0.034154 | 2.00E-06 | 1.66803 | 2.00E-06 | 0.02006 | 2.00E-06 | 1.7022 | 2.00E-06 |
| Gross Subacute Infarctions in Subcortex | CALM3 | Amyloid | Oligodendrocytes | Oli.4 | -0.020698 | 0.0002835 | -0.018229 | 2.00E-06 | 5.09105 | 2.00E-06 | -0.00359 | 2.00E-06 | 5.0728 | 2.00E-06 |

| | | | | | | | | | | | | | | |
|---|---|---|---|---|---|---|---|---|---|---|---|---|---|---|
| Gross Subacute Infarctions in Subcortex | CALM3 | Amyloid | Oligodendrocytes | Oli.9 | -0.051595 | 0.0102126 | 0.019842 | 0.016 | 2.99379 | 2.00E-06 | 0.00658 | 1.60E-02 | 3.0136 | 2.00E-06 |
| Gross Subacute Infarctions in Subcortex | CALM3 | Amyloid | Oligodendrocytes | Oli.10 | 0.004192 | 0.4764373 | -0.003108 | 0.012 | 1.96224 | 2.00E-06 | -0.00159 | 1.20E-02 | 1.9591 | 2.00E-06 |
| Gross Subacute Infarctions in Subcortex | CALM3 | Amyloid | Oligodendrocytes | Oli.12 | -0.013786 | 0.2452934 | 0.01383 | 2.00E-06 | 1.51125 | 2.00E-06 | 0.00907 | 2.00E-06 | 1.5251 | 2.00E-06 |
| Gross Subacute Infarctions in Subcortex | CALM3 | Tau | Astrocyte | Ast.1 | 0.009976 | 0.1772914 | 0.008583 | 0.02 | 0.28626 | 2.00E-06 | 0.02911 | 0.02 | 0.2948 | 2.00E-06 |
| Gross Subacute Infarctions in Subcortex | CALM3 | Tau | Astrocyte | Ast.2 | -0.021953 | 2.51E-08 | -0.030164 | 2.00E-06 | -0.52082 | 2.00E-06 | 0.05475 | 2.00E-06 | -0.551 | 2.00E-06 |
| Gross Subacute Infarctions in Subcortex | CALM3 | Tau | Astrocyte | Ast.3 | 0.006513 | 0.7248505 | 0.02393 | 2.00E-06 | 0.55643 | 2.00E-06 | 0.04123 | 2.00E-06 | 0.5804 | 2.00E-06 |
| Gross Subacute Infarctions in Subcortex | CALM3 | Tau | Oligodendrocytes | Oli.3 | -0.032296 | 0.1738721 | 0.046558 | 0.008 | -0.79079 | 2.00E-06 | -0.06256 | 8.00E-03 | -0.7442 | 2.00E-06 |
| Gross Subacute Infarctions any location | CALM3 | Amyloid | Astrocyte | Ast.1 | 0.009976 | 0.1772914 | 0.004123 | 0.016 | 1.31006 | 2.00E-06 | 0.00314 | 1.60E-02 | 1.3142 | 2.00E-06 |
| Gross Subacute Infarctions any location | CALM3 | Amyloid | Astrocyte | Ast.2 | -0.021953 | 2.51E-08 | 0.048681 | 2.00E-06 | 4.91041 | 2.00E-06 | 0.00982 | 2.00E-06 | 4.9591 | 2.00E-06 |
| Gross Subacute Infarctions any location | CALM3 | Amyloid | Astrocyte | Ast.3 | 0.006513 | 0.7248505 | 0.008608 | 0.008 | 0.7131 | 2.00E-06 | 0.01193 | 8.00E-03 | 0.7217 | 2.00E-06 |
| Gross Subacute Infarctions any location | CALM3 | Amyloid | Oligodendrocytes | Oli.4 | -0.020698 | 0.0002835 | -0.013831 | 2.00E-06 | 5.07434 | 2.00E-06 | -0.00273 | 2.00E-06 | 5.0605 | 2.00E-06 |
| Gross Subacute Infarctions any location | CALM3 | Amyloid | Oligodendrocytes | Oli.9 | -0.051595 | 0.0102126 | 0.01291 | 0.012 | 2.57 | 2.00E-06 | 0.005 | 1.20E-02 | 2.5829 | 2.00E-06 |
| Gross Subacute Infarctions any location | CALM3 | Amyloid | Oligodendrocytes | Oli.12 | -0.013786 | 0.2452934 | 0.006875 | 0.004 | 1.53729 | 2.00E-06 | 0.00445 | 4.00E-03 | 1.5442 | 2.00E-06 |
| Gross Subacute Infarctions any location | CALM3 | Tau | Astrocyte | Ast.1 | 0.009976 | 0.1772914 | 0.005405 | 0.016 | -0.01626 | 0.744 | -0.49798 | 0.832 | -0.0109 | 0.848 |
| Gross Subacute Infarctions any location | CALM3 | Tau | Astrocyte | Ast.2 | -0.021953 | 2.51E-08 | -0.04315 | 2.00E-06 | -0.53355 | 2.00E-06 | 0.07482 | 2.00E-06 | -0.5767 | 2.00E-06 |
| Gross Subacute Infarctions any location | CALM3 | Tau | Astrocyte | Ast.3 | 0.006513 | 0.7248505 | 0.014461 | 0.008 | -0.54715 | 2.00E-06 | -0.02715 | 8.00E-03 | -0.5327 | 2.00E-06 |
| Gross Infarctions in Brainstem regardless of age | CALM3 | Amyloid | Astrocyte | Ast.1 | 0.009976 | 0.1772914 | 0.020067 | 2.00E-06 | 0.56514 | 2.00E-06 | 0.03429 | 2.00E-06 | 0.5852 | 2.00E-06 |
| Gross Infarctions in Brainstem regardless of age | CALM3 | Amyloid | Astrocyte | Ast.2 | -0.021953 | 2.51E-08 | 0.145279 | 2.00E-06 | 5.46233 | 2.00E-06 | 0.02591 | 2.00E-06 | 5.6076 | 2.00E-06 |
| Gross Infarctions in Brainstem regardless of age | CALM3 | Amyloid | Astrocyte | Ast.3 | 0.006513 | 0.7248505 | 0.014098 | 2.00E-06 | -0.84852 | 2.00E-06 | -0.0169 | 2.00E-06 | -0.8344 | 2.00E-06 |
| Gross Infarctions in Brainstem regardless of age | CALM3 | Amyloid | Astrocyte | Ast.5 | 0.02911 | 0.0178496 | 0.025855 | 2.00E-06 | 3.4887 | 2.00E-06 | 0.00736 | 2.00E-06 | 3.5146 | 2.00E-06 |
| Gross Infarctions in Brainstem regardless of age | CALM3 | Amyloid | Oligodendrocytes | Oli.4 | -0.020698 | 0.0002835 | 0.054684 | 0.004 | 3.71189 | 2.00E-06 | 0.01452 | 4.00E-03 | 3.7666 | 2.00E-06 |
| Gross Infarctions in Brainstem regardless of age | CALM3 | Amyloid | Oligodendrocytes | Oli.10 | 0.004192 | 0.4764373 | 0.002087 | 0.048 | 1.98888 | 2.00E-06 | 0.00105 | 4.80E-02 | 1.991 | 2.00E-06 |
| Gross Infarctions in Brainstem regardless of age | CALM3 | Amyloid | Oligodendrocytes | Oli.11 | 0.001636 | 0.8503092 | 0.006711 | 2.00E-06 | -0.42515 | 2.00E-06 | -0.01604 | 2.00E-06 | -0.4184 | 2.00E-06 |
| Gross Infarctions in Brainstem regardless of age | CALM3 | Tau | Astrocyte | Ast.1 | 0.009976 | 0.1772914 | 0.027347 | 2.00E-06 | -1.88606 | 2.00E-06 | -0.01471 | 2.00E-06 | -1.8587 | 2.00E-06 |
| Gross Infarctions in Brainstem regardless of age | CALM3 | Tau | Astrocyte | Ast.2 | -0.021953 | 2.51E-08 | -0.124253 | 2.00E-06 | 0.0998 | 0.304 | 5.08085 | 0.712 | -0.0245 | 0.712 |
| Gross Infarctions in Brainstem regardless of age | CALM3 | Tau | Astrocyte | Ast.3 | 0.006513 | 0.7248505 | 0.02338 | 2.00E-06 | -2.23625 | 2.00E-06 | -0.01057 | 2.00E-06 | -2.2129 | 2.00E-06 |
| Gross Infarctions in Brainstem regardless of age | CALM3 | Tau | Astrocyte | Ast.5 | 0.02911 | 0.0178496 | 0.050768 | 2.00E-06 | 6.32592 | 2.00E-06 | 0.00796 | 2.00E-06 | 6.3767 | 2.00E-06 |
| Gross Infarctions in Brainstem regardless of age | CALM3 | Tau | Oligodendrocytes | Oli.11 | 0.001636 | 0.8503092 | 0.007648 | 2.00E-06 | 1.68092 | 2.00E-06 | 0.00453 | 2.00E-06 | 1.6886 | 2.00E-06 |
| Gross Infarctions in Cortex regardless of age | CALM3 | Amyloid | Astrocyte | Ast.1 | 0.009976 | 0.1772914 | 0.003224 | 0.028 | 0.43168 | 2.00E-06 | 0.00741 | 2.80E-02 | 0.4349 | 2.00E-06 |
| Gross Infarctions in Cortex regardless of age | CALM3 | Amyloid | Astrocyte | Ast.2 | -0.021953 | 2.51E-08 | 0.044503 | 2.00E-06 | 2.81368 | 2.00E-06 | 0.01557 | 2.00E-06 | 2.8582 | 2.00E-06 |
| Gross Infarctions in Cortex regardless of age | CALM3 | Amyloid | Astrocyte | Ast.5 | 0.02911 | 0.0178496 | -0.018016 | 2.00E-06 | 1.79425 | 2.00E-06 | -0.01014 | 2.00E-06 | 1.7762 | 2.00E-06 |
| Gross Infarctions in Cortex regardless of age | CALM3 | Amyloid | Astrocyte | Ast.6 | -0.079942 | 9.65E-05 | 0.008613 | 0.024 | -2.00184 | 2.00E-06 | -0.00432 | 2.40E-02 | -1.9932 | 2.00E-06 |
| Gross Infarctions in Cortex regardless of age | CALM3 | Amyloid | Astrocyte | Ast.8 | 0.068868 | 0.1961649 | -0.11795 | 2.00E-06 | -1.58553 | 2.00E-06 | 0.06924 | 2.00E-06 | -1.7035 | 2.00E-06 |
| Gross Infarctions in Cortex regardless of age | CALM3 | Amyloid | Oligodendrocytes | Oli.3 | -0.032296 | 0.1738721 | -0.017866 | 0.004 | 0.81845 | 2.00E-06 | -0.02232 | 4.00E-03 | 0.8006 | 2.00E-06 |

| | | | | | | | | | | | | | | |
|---|---|---|---|---|---|---|---|---|---|---|---|---|---|---|
| Gross Infarctions in Cortex regardless of age | CALM3 | Amyloid | Oligodendrocytes | Oli.9 | -0.051595 | 0.0102126 | -0.010553 | 0.028 | 0.58838 | 2.00E-06 | -0.01826 | 2.80E-02 | 0.5778 | 2.00E-06 |
| Gross Infarctions in Cortex regardless of age | CALM3 | Amyloid | Oligodendrocytes | Oli.11 | 0.001636 | 0.8503092 | -0.002763 | 2.00E-06 | 0.50275 | 2.00E-06 | -0.00553 | 2.00E-06 | 0.5 | 2.00E-06 |
| Gross Infarctions in Cortex regardless of age | CALM3 | Tau | Astrocyte | Ast.1 | 0.009976 | 0.1772914 | 0.004168 | 0.028 | 0.19858 | 2.00E-06 | 0.02055 | 2.80E-02 | 0.2028 | 2.00E-06 |
| Gross Infarctions in Cortex regardless of age | CALM3 | Tau | Astrocyte | Ast.2 | -0.021953 | 2.51E-08 | -0.039219 | 2.00E-06 | 2.59876 | 2.00E-06 | -0.01532 | 2.00E-06 | 2.5595 | 2.00E-06 |
| Gross Infarctions in Cortex regardless of age | CALM3 | Tau | Astrocyte | Ast.5 | 0.02911 | 0.0178496 | -0.033751 | 2.00E-06 | 2.10076 | 2.00E-06 | -0.01633 | 2.00E-06 | 2.067 | 2.00E-06 |
| Gross Infarctions in Cortex regardless of age | CALM3 | Tau | Astrocyte | Ast.9 | 0.274467 | 4.65E-24 | 0.06833 | 0.02 | 2.82805 | 2.00E-06 | 0.02359 | 0.02 | 2.8964 | 2.00E-06 |
| Gross Infarctions in Cortex regardless of age | CALM3 | Tau | Oligodendrocytes | Oli.1 | -0.029595 | 0.0716711 | 0.008252 | 0.04 | -0.11341 | 0.456 | -0.07847 | 0.484 | -0.1052 | 0.476 |
| Gross Infarctions in Cortex regardless of age | CALM3 | Tau | Oligodendrocytes | Oli.3 | -0.032296 | 0.1738721 | -0.018946 | 0.012 | 0.41613 | 0.016 | -0.0477 | 3.60E-02 | 0.3972 | 0.024 |
| Gross Infarctions in Cortex regardless of age | CALM3 | Tau | Oligodendrocytes | Oli.11 | 0.001636 | 0.8503092 | -0.003427 | 2.00E-06 | -0.13148 | 0.024 | 0.0254 | 0.02 | -0.1349 | 0.02 |
| Gross infarctions in subcortex regardless of age | CALM3 | Amyloid | Astrocyte | Ast.1 | 0.009976 | 0.1772914 | -0.004665 | 2.00E-06 | 0.36766 | 2.00E-06 | -0.01285 | 2.00E-06 | 0.363 | 2.00E-06 |
| Gross infarctions in subcortex regardless of age | CALM3 | Amyloid | Astrocyte | Ast.2 | -0.021953 | 2.51E-08 | -0.040622 | 2.00E-06 | 2.31389 | 2.00E-06 | -0.01787 | 2.00E-06 | 2.2733 | 2.00E-06 |
| Gross infarctions in subcortex regardless of age | CALM3 | Amyloid | Astrocyte | Ast.5 | 0.02911 | 0.0178496 | -0.027269 | 2.00E-06 | 1.42075 | 2.00E-06 | -0.01957 | 2.00E-06 | 1.3935 | 2.00E-06 |
| Gross infarctions in subcortex regardless of age | CALM3 | Amyloid | Astrocyte | Ast.6 | -0.079942 | 9.65E-05 | -0.015643 | 0.012 | -0.0056 | 0.948 | 0.73622 | 0.84 | -0.0212 | 0.844 |
| Gross infarctions in subcortex regardless of age | CALM3 | Amyloid | Astrocyte | Ast.7 | -0.201201 | 1.70E-06 | 0.036066 | 0.02 | -1.63381 | 2.00E-06 | -0.02257 | 0.02 | -1.5977 | 2.00E-06 |
| Gross infarctions in subcortex regardless of age | CALM3 | Amyloid | Oligodendrocytes | Oli.3 | -0.032296 | 0.1738721 | 0.00897 | 0.04 | 0.3207 | 0.004 | 0.02721 | 0.04 | 0.3297 | 2.00E-06 |
| Gross infarctions in subcortex regardless of age | CALM3 | Amyloid | Oligodendrocytes | Oli.4 | -0.020698 | 0.0002835 | -0.007162 | 2.00E-06 | 2.89323 | 2.00E-06 | -0.00248 | 2.00E-06 | 2.8861 | 2.00E-06 |
| Gross infarctions in subcortex regardless of age | CALM3 | Amyloid | Oligodendrocytes | Oli.8 | -0.058259 | 0.0139395 | 0.006401 | 0.008 | 0.32173 | 2.00E-06 | 0.01951 | 8.00E-03 | 0.3281 | 2.00E-06 |
| Gross infarctions in subcortex regardless of age | CALM3 | Amyloid | Oligodendrocytes | Oli.9 | -0.051595 | 0.0102126 | 0.006679 | 0.012 | 0.33788 | 2.00E-06 | 0.01938 | 1.20E-02 | 0.3446 | 2.00E-06 |
| Gross infarctions in subcortex regardless of age | CALM3 | Amyloid | Oligodendrocytes | Oli.10 | 0.004192 | 0.4764373 | -0.000765 | 0.024 | 0.8824 | 2.00E-06 | -0.00087 | 2.40E-02 | 0.8816 | 2.00E-06 |
| Gross infarctions in subcortex regardless of age | CALM3 | Tau | Astrocyte | Ast.1 | 0.009976 | 0.1772914 | -0.005979 | 2.00E-06 | 0.35358 | 2.00E-06 | -0.0172 | 2.00E-06 | 0.3476 | 2.00E-06 |
| Gross infarctions in subcortex regardless of age | CALM3 | Tau | Astrocyte | Ast.2 | -0.021953 | 2.51E-08 | 0.025132 | 2.00E-06 | 1.01939 | 2.00E-06 | 0.02406 | 2.00E-06 | 1.0445 | 2.00E-06 |
| Gross infarctions in subcortex regardless of age | CALM3 | Tau | Astrocyte | Ast.5 | 0.02911 | 0.0178496 | -0.052911 | 2.00E-06 | 2.66753 | 2.00E-06 | -0.02024 | 2.00E-06 | 2.6146 | 2.00E-06 |
| Gross infarctions in subcortex regardless of age | CALM3 | Tau | Astrocyte | Ast.6 | -0.079942 | 9.65E-05 | 0.01615 | 0.036 | -0.96509 | 2.00E-06 | -0.01702 | 3.60E-02 | -0.9489 | 2.00E-06 |
| Gross infarctions in subcortex regardless of age | CALM3 | Tau | Astrocyte | Ast.10 | 0.110275 | 2.66E-06 | -0.055639 | 2.00E-06 | 5.93406 | 2.00E-06 | -0.00946 | 2.00E-06 | 5.8784 | 2.00E-06 |
| Gross infarctions in subcortex regardless of age | CALM3 | Tau | Oligodendrocytes | Oli.3 | -0.032296 | 0.1738721 | 0.00974 | 0.048 | 0.56094 | 2.00E-06 | 0.01707 | 4.80E-02 | 0.5707 | 2.00E-06 |
| Gross infarctions in subcortex regardless of age | CALM3 | Tau | Oligodendrocytes | Oli.8 | -0.058259 | 0.0139395 | 0.006088 | 0.012 | 0.47652 | 2.00E-06 | 0.01261 | 1.20E-02 | 0.4826 | 2.00E-06 |
| Micro Acute Infarctions in Cortex | CALM3 | Amyloid | Astrocyte | Ast.3 | 0.006513 | 0.7248505 | -0.033638 | 0.004 | 0.60717 | 0.004 | -0.05865 | 8.00E-03 | 0.5735 | 0.004 |
| Micro Acute Infarctions in Cortex | CALM3 | Amyloid | Astrocyte | Ast.5 | 0.02911 | 0.0178496 | -0.013837 | 0.02 | 3.10316 | 2.00E-06 | -0.00448 | 0.02 | 3.0893 | 2.00E-06 |
| Micro Acute Infarctions in Cortex | CALM3 | Amyloid | Oligodendrocytes | Oli.11 | 0.001636 | 0.8503092 | -0.005532 | 0.04 | 0.5233 | 2.00E-06 | -0.01069 | 0.04 | 0.5178 | 2.00E-06 |
| Micro Acute Infarctions in Cortex | CALM3 | Tau | Astrocyte | Ast.3 | 0.006513 | 0.7248505 | -0.055115 | 0.004 | -0.10086 | 0.728 | 0.35337 | 0.584 | -0.156 | 0.58 |
| Micro Acute Infarctions in Cortex | CALM3 | Tau | Astrocyte | Ast.5 | 0.02911 | 0.0178496 | -0.026188 | 0.02 | 2.82794 | 2.00E-06 | -0.00935 | 0.02 | 2.8018 | 2.00E-06 |
| Micro Acute Infarctions in Cortex | CALM3 | Tau | Oligodendrocytes | Oli.11 | 0.001636 | 0.8503092 | -0.007141 | 0.04 | -0.53773 | 0.008 | 0.01311 | 0.04 | -0.5449 | 0.008 |
| Micro Acute Infarctions regardless of location | CALM3 | Amyloid | Astrocyte | Ast.1 | 0.009976 | 0.1772914 | -0.03262 | 2.00E-06 | -1.14299 | 2.00E-06 | 0.02775 | 2.00E-06 | -1.1756 | 2.00E-06 |
| Micro Acute Infarctions regardless of location | CALM3 | Amyloid | Astrocyte | Ast.3 | 0.006513 | 0.7248505 | -0.027896 | 2.00E-06 | 0.00548 | 0.936 | 1.24454 | 0.868 | -0.0224 | 0.868 |

| | | | | | | | | | | | | | | |
|---|---|---|---|---|---|---|---|---|---|---|---|---|---|---|
| Micro Acute Infarctions regardless of location | CALM3 | Amyloid | Astrocyte | Ast.5 | 0.02911 | 0.0178496 | -0.011903 | 0.044 | 3.07124 | 2.00E-06 | -0.00389 | 4.40E-02 | 3.0593 | 2.00E-06 |
| Micro Acute Infarctions regardless of location | CALM3 | Amyloid | Oligodendrocytes | Oli.10 | 0.004192 | 0.4764373 | 0.001712 | 0.044 | 1.74887 | 2.00E-06 | 0.00098 | 4.40E-02 | 1.7506 | 2.00E-06 |
| Micro Acute Infarctions regardless of location | CALM3 | Tau | Astrocyte | Ast.1 | 0.009976 | 0.1772914 | -0.043818 | 2.00E-06 | 1.292 | 2.00E-06 | -0.03511 | 2.00E-06 | 1.2482 | 2.00E-06 |
| Micro Acute Infarctions regardless of location | CALM3 | Tau | Astrocyte | Ast.3 | 0.006513 | 0.7248505 | -0.045754 | 2.00E-06 | -0.59628 | 2.00E-06 | 0.07126 | 2.00E-06 | -0.642 | 2.00E-06 |
| Micro Acute Infarctions regardless of location | CALM3 | Tau | Astrocyte | Ast.5 | 0.02911 | 0.0178496 | -0.022607 | 0.044 | 2.80335 | 2.00E-06 | -0.00813 | 4.40E-02 | 2.7807 | 2.00E-06 |
| Micro Chronic Infarctions in Cortex | CALM3 | Amyloid | Astrocyte | Ast.1 | 0.009976 | 0.1772914 | 0.005637 | 2.00E-06 | 1.31124 | 2.00E-06 | 0.00428 | 2.00E-06 | 1.3169 | 2.00E-06 |
| Micro Chronic Infarctions in Cortex | CALM3 | Amyloid | Astrocyte | Ast.2 | -0.021953 | 2.51E-08 | 0.049893 | 2.00E-06 | -0.28159 | 0.012 | -0.21534 | 3.20E-02 | -0.2317 | 0.032 |
| Micro Chronic Infarctions in Cortex | CALM3 | Amyloid | Astrocyte | Ast.3 | 0.006513 | 0.7248505 | 0.008057 | 0.012 | 0.66448 | 2.00E-06 | 0.01198 | 1.20E-02 | 0.6725 | 2.00E-06 |
| Micro Chronic Infarctions in Cortex | CALM3 | Amyloid | Astrocyte | Ast.5 | 0.02911 | 0.0178496 | 0.018051 | 2.00E-06 | 0.14219 | 0.064 | 0.11265 | 5.20E-02 | 0.1602 | 0.052 |
| Micro Chronic Infarctions in Cortex | CALM3 | Amyloid | Oligodendrocytes | Oli.2 | 0.024064 | 0.0687984 | -0.004816 | 2.00E-06 | 0.71225 | 2.00E-06 | -0.00681 | 2.00E-06 | 0.7074 | 2.00E-06 |
| Micro Chronic Infarctions in Cortex | CALM3 | Amyloid | Oligodendrocytes | Oli.4 | -0.020698 | 0.0002835 | 0.011555 | 2.00E-06 | -1.43817 | 2.00E-06 | -0.0081 | 2.00E-06 | -1.4266 | 2.00E-06 |
| Micro Chronic Infarctions in Cortex | CALM3 | Amyloid | Oligodendrocytes | Oli.8 | -0.058259 | 0.0139395 | 0.013666 | 2.00E-06 | 0.96754 | 2.00E-06 | 0.01393 | 2.00E-06 | 0.9812 | 2.00E-06 |
| Micro Chronic Infarctions in Cortex | CALM3 | Amyloid | Oligodendrocytes | Oli.13 | -0.00402 | 0.7758131 | 0.003692 | 0.048 | 0.06054 | 0.448 | 0.05748 | 0.432 | 0.0642 | 0.416 |
| Micro Chronic Infarctions in Cortex | CALM3 | Tau | Astrocyte | Ast.1 | 0.009976 | 0.1772914 | 0.007498 | 2.00E-06 | 0.04094 | 0.332 | 0.15479 | 0.272 | 0.0484 | 0.272 |
| Micro Chronic Infarctions in Cortex | CALM3 | Tau | Astrocyte | Ast.2 | -0.021953 | 2.51E-08 | -0.034582 | 2.00E-06 | -1.70532 | 2.00E-06 | 0.01988 | 2.00E-06 | -1.7399 | 2.00E-06 |
| Micro Chronic Infarctions in Cortex | CALM3 | Tau | Astrocyte | Ast.3 | 0.006513 | 0.7248505 | 0.013588 | 0.012 | -0.80289 | 2.00E-06 | -0.01722 | 1.20E-02 | -0.7893 | 2.00E-06 |
| Micro Chronic Infarctions in Cortex | CALM3 | Tau | Astrocyte | Ast.5 | 0.02911 | 0.0178496 | 0.035443 | 2.00E-06 | 0.03086 | 0.688 | 0.53459 | 0.424 | 0.0663 | 0.424 |
| Micro Chronic Infarctions in Cortex | CALM3 | Tau | Oligodendrocytes | Oli.8 | -0.058259 | 0.0139395 | 0.014733 | 0.004 | -0.64518 | 2.00E-06 | -0.02337 | 4.00E-03 | -0.6304 | 2.00E-06 |
| Micro Chronic Infarctions in Subcortex | CALM3 | Amyloid | Astrocyte | Ast.2 | -0.021953 | 2.51E-08 | 0.099382 | 2.00E-06 | 2.67597 | 2.00E-06 | 0.03581 | 2.00E-06 | 2.7753 | 2.00E-06 |
| Micro Chronic Infarctions in Subcortex | CALM3 | Amyloid | Astrocyte | Ast.5 | 0.02911 | 0.0178496 | 0.017671 | 2.00E-06 | 1.1033 | 2.00E-06 | 0.01576 | 2.00E-06 | 1.121 | 2.00E-06 |
| Micro Chronic Infarctions in Subcortex | CALM3 | Amyloid | Astrocyte | Ast.6 | -0.079942 | 9.65E-05 | 0.016737 | 0.004 | -0.75747 | 2.00E-06 | -0.0226 | 4.00E-03 | -0.7407 | 2.00E-06 |
| Micro Chronic Infarctions in Subcortex | CALM3 | Amyloid | Oligodendrocytes | Oli.2 | 0.024064 | 0.0687984 | -0.003667 | 0.008 | -0.95213 | 2.00E-06 | 0.00384 | 8.00E-03 | -0.9558 | 2.00E-06 |
| Micro Chronic Infarctions in Subcortex | CALM3 | Amyloid | Oligodendrocytes | Oli.3 | -0.032296 | 0.1738721 | -0.020343 | 0.004 | 0.37153 | 0.004 | -0.05793 | 1.20E-02 | 0.3512 | 0.008 |
| Micro Chronic Infarctions in Subcortex | CALM3 | Amyloid | Oligodendrocytes | Oli.4 | -0.020698 | 0.0002835 | -0.017019 | 2.00E-06 | 2.87168 | 2.00E-06 | -0.00596 | 2.00E-06 | 2.8547 | 2.00E-06 |
| Micro Chronic Infarctions in Subcortex | CALM3 | Amyloid | Oligodendrocytes | Oli.10 | 0.004192 | 0.4764373 | 0.003839 | 0.036 | 0.20578 | 2.00E-06 | 0.01832 | 3.60E-02 | 0.2096 | 2.00E-06 |
| Micro Chronic Infarctions in Subcortex | CALM3 | Tau | Astrocyte | Ast.2 | -0.021953 | 2.51E-08 | -0.077803 | 2.00E-06 | -0.58641 | 2.00E-06 | 0.11714 | 2.00E-06 | -0.6642 | 2.00E-06 |
| Micro Chronic Infarctions in Subcortex | CALM3 | Tau | Astrocyte | Ast.5 | 0.02911 | 0.0178496 | 0.035337 | 2.00E-06 | 1.47454 | 2.00E-06 | 0.0234 | 2.00E-06 | 1.5099 | 2.00E-06 |
| Micro Chronic Infarctions in Subcortex | CALM3 | Tau | Astrocyte | Ast.9 | 0.274467 | 4.65E-24 | 0.063535 | 2.00E-06 | 1.18942 | 2.00E-06 | 0.05071 | 2.00E-06 | 1.253 | 2.00E-06 |
| Micro Chronic Infarctions in Subcortex | CALM3 | Tau | Oligodendrocytes | Oli.3 | -0.032296 | 0.1738721 | -0.023238 | 0.012 | 0.8989 | 2.00E-06 | -0.02654 | 1.20E-02 | 0.8757 | 2.00E-06 |
| Chronic microinfarcts (regardless of location) | CALM3 | Amyloid | Astrocyte | Ast.2 | -0.021953 | 2.51E-08 | 0.068355 | 2.00E-06 | 1.24736 | 2.00E-06 | 0.05195 | 2.00E-06 | 1.3157 | 2.00E-06 |
| Chronic microinfarcts (regardless of location) | CALM3 | Amyloid | Astrocyte | Ast.5 | 0.02911 | 0.0178496 | 0.006499 | 0.024 | 0.54214 | 2.00E-06 | 0.01185 | 2.40E-02 | 0.5486 | 2.00E-06 |
| Chronic microinfarcts (regardless of location) | CALM3 | Amyloid | Astrocyte | Ast.6 | -0.079942 | 9.65E-05 | 0.008125 | 0.028 | 0.34446 | 2.00E-06 | 0.02304 | 2.80E-02 | 0.3526 | 2.00E-06 |
| Chronic microinfarcts (regardless of location) | CALM3 | Amyloid | Oligodendrocytes | Oli.2 | 0.024064 | 0.0687984 | -0.003826 | 2.00E-06 | -0.32772 | 2.00E-06 | 0.01154 | 2.00E-06 | -0.3315 | 2.00E-06 |
| Chronic microinfarcts (regardless of location) | CALM3 | Amyloid | Oligodendrocytes | Oli.3 | -0.032296 | 0.1738721 | -0.01035 | 0.04 | 0.67173 | 2.00E-06 | -0.01565 | 0.04 | 0.6614 | 2.00E-06 |

| | | | | | | | | | | | | | | |
|---|---|---|---|---|---|---|---|---|---|---|---|---|---|---|
| Chronic microinfarcts (regardless of location) | CALM3 | Amyloid | Oligodendrocytes | Oli.8 | -0.058259 | 0.0139395 | 0.006961 | 0.04 | 0.28846 | 2.00E-06 | 0.02356 | 0.04 | 0.2954 | 2.00E-06 |
| Chronic microinfarcts (regardless of location) | CALM3 | Tau | Astrocyte | Ast.2 | -0.021953 | 2.51E-08 | -0.048173 | 2.00E-06 | -1.31726 | 2.00E-06 | 0.03528 | 2.00E-06 | -1.3654 | 2.00E-06 |
| Chronic microinfarcts (regardless of location) | CALM3 | Tau | Astrocyte | Ast.5 | 0.02911 | 0.0178496 | 0.012726 | 0.024 | 0.83676 | 2.00E-06 | 0.01498 | 2.40E-02 | 0.8495 | 2.00E-06 |
| Chronic microinfarcts (regardless of location) | CALM3 | Tau | Astrocyte | Ast.8 | 0.068868 | 0.1961649 | 0.237906 | 2.00E-06 | -7.277 | 2.00E-06 | -0.0338 | 2.00E-06 | -7.0391 | 2.00E-06 |
| Chronic microinfarcts (regardless of location) | CALM3 | Tau | Astrocyte | Ast.9 | 0.274467 | 4.65E-24 | 0.040319 | 0.004 | -2.44806 | 2.00E-06 | -0.01675 | 4.00E-03 | -2.4077 | 2.00E-06 |
| Chronic microinfarcts (regardless of location) | CALM3 | Tau | Oligodendrocytes | Oli.1 | -0.029595 | 0.0716711 | 0.008333 | 0.032 | 0.2374 | 0.164 | 0.03391 | 0.18 | 0.2457 | 0.148 |
| Chronic microinfarcts (regardless of location) | CALM3 | Tau | Oligodendrocytes | Oli.3 | -0.032296 | 0.1738721 | -0.011082 | 0.048 | 0.226 | 0.224 | -0.05157 | 0.288 | 0.2149 | 0.248 |
| Chronic microinfarcts (regardless of location) | CALM3 | Tau | Oligodendrocytes | Oli.8 | -0.058259 | 0.0139395 | 0.00692 | 0.044 | -0.43159 | 2.00E-06 | -0.01629 | 4.40E-02 | -0.4247 | 2.00E-06 |
| Micro subacute infarctions in cortex | CALM3 | Amyloid | Astrocyte | Ast.3 | 0.006513 | 0.7248505 | 0.032226 | 2.00E-06 | 1.48634 | 2.00E-06 | 0.02122 | 2.00E-06 | 1.5186 | 2.00E-06 |
| Micro subacute infarctions in cortex | CALM3 | Amyloid | Astrocyte | Ast.5 | 0.02911 | 0.0178496 | 0.017744 | 0.032 | -1.44049 | 2.00E-06 | -0.01247 | 3.20E-02 | -1.4227 | 2.00E-06 |
| Micro subacute infarctions in cortex | CALM3 | Amyloid | Oligodendrocytes | Oli.3 | -0.032296 | 0.1738721 | 0.024162 | 0.044 | -0.1754 | 0.568 | -0.15976 | 0.62 | -0.1512 | 0.6 |
| Micro subacute infarctions in cortex | CALM3 | Amyloid | Oligodendrocytes | Oli.9 | -0.051595 | 0.0102126 | 0.019541 | 0.016 | 1.53031 | 2.00E-06 | 0.01261 | 1.60E-02 | 1.5498 | 2.00E-06 |
| Micro subacute infarctions in cortex | CALM3 | Tau | Astrocyte | Ast.3 | 0.006513 | 0.7248505 | 0.051683 | 2.00E-06 | 4.78669 | 2.00E-06 | 0.01068 | 2.00E-06 | 4.8384 | 2.00E-06 |
| Micro subacute infarctions in cortex | CALM3 | Tau | Astrocyte | Ast.5 | 0.02911 | 0.0178496 | 0.034422 | 0.032 | -1.69941 | 2.00E-06 | -0.02067 | 3.20E-02 | -1.665 | 2.00E-06 |
| Micro Subacute Infarctions in Subcortex | CALM3 | Amyloid | Astrocyte | Ast.1 | 0.009976 | 0.1772914 | -0.011398 | 2.00E-06 | -1.83224 | 2.00E-06 | 0.00618 | 2.00E-06 | -1.8436 | 2.00E-06 |
| Micro Subacute Infarctions in Subcortex | CALM3 | Amyloid | Astrocyte | Ast.3 | 0.006513 | 0.7248505 | -0.025079 | 2.00E-06 | -1.82107 | 2.00E-06 | 0.01358 | 2.00E-06 | -1.8461 | 2.00E-06 |
| Micro Subacute Infarctions in Subcortex | CALM3 | Amyloid | Astrocyte | Ast.5 | 0.02911 | 0.0178496 | 0.033944 | 2.00E-06 | 0.87399 | 2.00E-06 | 0.03739 | 2.00E-06 | 0.9079 | 2.00E-06 |
| Micro Subacute Infarctions in Subcortex | CALM3 | Amyloid | Oligodendrocytes | Oli.10 | 0.004192 | 0.4764373 | 0.004628 | 0.016 | -1.17786 | 2.00E-06 | -0.00394 | 1.60E-02 | -1.1732 | 2.00E-06 |
| Micro Subacute Infarctions in Subcortex | CALM3 | Amyloid | Oligodendrocytes | Oli.11 | 0.001636 | 0.8503092 | -0.00459 | 2.00E-06 | -0.87981 | 2.00E-06 | 0.00519 | 2.00E-06 | -0.8844 | 2.00E-06 |
| Micro Subacute Infarctions in Subcortex | CALM3 | Tau | Astrocyte | Ast.1 | 0.009976 | 0.1772914 | -0.014987 | 2.00E-06 | -0.92706 | 2.00E-06 | 0.01591 | 2.00E-06 | -0.942 | 2.00E-06 |
| Micro Subacute Infarctions in Subcortex | CALM3 | Tau | Astrocyte | Ast.3 | 0.006513 | 0.7248505 | -0.042451 | 2.00E-06 | -1.04496 | 2.00E-06 | 0.03904 | 2.00E-06 | -1.0874 | 2.00E-06 |
| Micro Subacute Infarctions in Subcortex | CALM3 | Tau | Astrocyte | Ast.5 | 0.02911 | 0.0178496 | 0.067604 | 2.00E-06 | 1.31142 | 2.00E-06 | 0.04902 | 2.00E-06 | 1.379 | 2.00E-06 |
| Micro Subacute Infarctions in Subcortex | CALM3 | Tau | Oligodendrocytes | Oli.11 | 0.001636 | 0.8503092 | -0.006677 | 2.00E-06 | 0.51742 | 2.00E-06 | -0.01307 | 2.00E-06 | 0.5107 | 2.00E-06 |
| Micro subacute infarctions regardless of location | CALM3 | Amyloid | Astrocyte | Ast.1 | 0.009976 | 0.1772914 | -0.008095 | 2.00E-06 | -1.52592 | 2.00E-06 | 0.00528 | 2.00E-06 | -1.534 | 2.00E-06 |
| Micro subacute infarctions regardless of location | CALM3 | Amyloid | Astrocyte | Ast.5 | 0.02911 | 0.0178496 | 0.035981 | 2.00E-06 | 0.79029 | 2.00E-06 | 0.04355 | 2.00E-06 | 0.8263 | 2.00E-06 |
| Micro subacute infarctions regardless of location | CALM3 | Amyloid | Oligodendrocytes | Oli.8 | -0.058259 | 0.0139395 | -0.014749 | 2.00E-06 | -1.31015 | 2.00E-06 | 0.01113 | 2.00E-06 | -1.3249 | 2.00E-06 |
| Micro subacute infarctions regardless of location | CALM3 | Amyloid | Oligodendrocytes | Oli.10 | 0.004192 | 0.4764373 | 0.00399 | 0.016 | -0.54744 | 2.00E-06 | -0.00734 | 1.60E-02 | -0.5434 | 2.00E-06 |
| Micro subacute infarctions regardless of location | CALM3 | Amyloid | Oligodendrocytes | Oli.11 | 0.001636 | 0.8503092 | -0.003712 | 2.00E-06 | -1.23763 | 2.00E-06 | 0.00299 | 2.00E-06 | -1.2413 | 2.00E-06 |
| Micro subacute infarctions regardless of location | CALM3 | Tau | Astrocyte | Ast.1 | 0.009976 | 0.1772914 | -0.010639 | 2.00E-06 | -0.71397 | 2.00E-06 | 0.01468 | 2.00E-06 | -0.7246 | 2.00E-06 |
| Micro subacute infarctions regardless of location | CALM3 | Tau | Astrocyte | Ast.5 | 0.02911 | 0.0178496 | 0.071197 | 2.00E-06 | 1.29809 | 2.00E-06 | 0.052 | 2.00E-06 | 1.3693 | 2.00E-06 |
| Micro subacute infarctions regardless of location | CALM3 | Tau | Oligodendrocytes | Oli.8 | -0.058259 | 0.0139395 | -0.014962 | 0.004 | -0.09522 | 0.576 | 0.13579 | 0.536 | -0.1102 | 0.532 |
| Micro subacute infarctions regardless of location | CALM3 | Tau | Oligodendrocytes | Oli.11 | 0.001636 | 0.8503092 | -0.005525 | 2.00E-06 | 0.17237 | 0.004 | -0.03311 | 4.00E-03 | 0.1668 | 0.004 |
| Micro Infarctions in Brainstem regardless of age | CALM3 | Amyloid | Astrocyte | Ast.1 | 0.009976 | 0.1772914 | -0.025691 | 2.00E-06 | -1.74729 | 2.00E-06 | 0.01449 | 2.00E-06 | -1.773 | 2.00E-06 |
| Micro Infarctions in Brainstem regardless of age | CALM3 | Amyloid | Astrocyte | Ast.3 | 0.006513 | 0.7248505 | -0.041575 | 2.00E-06 | -1.7071 | 2.00E-06 | 0.02377 | 2.00E-06 | -1.7487 | 2.00E-06 |

| | | | | | | | | | | | | | | |
|---|---|---|---|---|---|---|---|---|---|---|---|---|---|---|
| Micro Infarctions in Brainstem regardless of age | CALM3 | Amyloid | Oligodendrocytes | Oli.2 | 0.024064 | 0.0687984 | -0.010045 | 2.00E-06 | -0.67672 | 2.00E-06 | 0.01463 | 2.00E-06 | -0.6868 | 2.00E-06 |
| Micro Infarctions in Brainstem regardless of age | CALM3 | Amyloid | Oligodendrocytes | Oli.3 | -0.032296 | 0.1738721 | -0.032639 | 0.004 | -1.72855 | 2.00E-06 | 0.01853 | 4.00E-03 | -1.7612 | 2.00E-06 |
| Micro Infarctions in Brainstem regardless of age | CALM3 | Amyloid | Oligodendrocytes | Oli.6 | 0.018406 | 0.2704794 | -0.010072 | 0.048 | -0.47282 | 2.00E-06 | 0.02086 | 4.80E-02 | -0.4829 | 2.00E-06 |
| Micro Infarctions in Brainstem regardless of age | CALM3 | Amyloid | Oligodendrocytes | Oli.8 | -0.058259 | 0.0139395 | -0.044997 | 2.00E-06 | -1.82771 | 2.00E-06 | 0.02403 | 2.00E-06 | -1.8727 | 2.00E-06 |
| Micro Infarctions in Brainstem regardless of age | CALM3 | Amyloid | Oligodendrocytes | Oli.9 | -0.051595 | 0.0102126 | -0.019234 | 0.008 | -1.2045 | 2.00E-06 | 0.01572 | 8.00E-03 | -1.2237 | 2.00E-06 |
| Micro Infarctions in Brainstem regardless of age | CALM3 | Amyloid | Oligodendrocytes | Oli.10 | 0.004192 | 0.4764373 | 0.014224 | 0.004 | -1.34741 | 2.00E-06 | -0.01067 | 4.00E-03 | -1.3332 | 2.00E-06 |
| Micro Infarctions in Brainstem regardless of age | CALM3 | Amyloid | Oligodendrocytes | Oli.11 | 0.001636 | 0.8503092 | -0.00473 | 2.00E-06 | -1.4698 | 2.00E-06 | 0.00321 | 2.00E-06 | -1.4745 | 2.00E-06 |
| Micro Infarctions in Brainstem regardless of age | CALM3 | Amyloid | Oligodendrocytes | Oli.12 | -0.013786 | 0.2452934 | -0.035963 | 2.00E-06 | -1.76805 | 2.00E-06 | 0.01993 | 2.00E-06 | -1.804 | 2.00E-06 |
| Micro Infarctions in Brainstem regardless of age | CALM3 | Tau | Astrocyte | Ast.1 | 0.009976 | 0.1772914 | -0.034321 | 2.00E-06 | -0.85888 | 2.00E-06 | 0.03843 | 2.00E-06 | -0.8932 | 2.00E-06 |
| Micro Infarctions in Brainstem regardless of age | CALM3 | Tau | Astrocyte | Ast.3 | 0.006513 | 0.7248505 | -0.070504 | 2.00E-06 | -1.0928 | 2.00E-06 | 0.06061 | 2.00E-06 | -1.1633 | 2.00E-06 |
| Micro Infarctions in Brainstem regardless of age | CALM3 | Tau | Oligodendrocytes | Oli.1 | -0.029595 | 0.0716711 | -0.031902 | 0.02 | -1.84473 | 2.00E-06 | 0.017 | 0.02 | -1.8766 | 2.00E-06 |
| Micro Infarctions in Brainstem regardless of age | CALM3 | Tau | Oligodendrocytes | Oli.3 | -0.032296 | 0.1738721 | -0.035788 | 0.012 | -1.99673 | 2.00E-06 | 0.01761 | 1.20E-02 | -2.0325 | 2.00E-06 |
| Micro Infarctions in Brainstem regardless of age | CALM3 | Tau | Oligodendrocytes | Oli.8 | -0.058259 | 0.0139395 | -0.045279 | 0.004 | -0.90198 | 2.00E-06 | 0.0478 | 4.00E-03 | -0.9473 | 2.00E-06 |
| Micro Infarctions in Brainstem regardless of age | CALM3 | Tau | Oligodendrocytes | Oli.11 | 0.001636 | 0.8503092 | -0.006237 | 2.00E-06 | -1.57133 | 2.00E-06 | 0.00395 | 2.00E-06 | -1.5776 | 2.00E-06 |
| Micro subacute infarctions regardless of age | CALM3 | Amyloid | Astrocyte | Ast.2 | -0.021953 | 2.51E-08 | 0.054211 | 2.00E-06 | -0.27278 | 0.016 | -0.24802 | 4.40E-02 | -0.2186 | 0.044 |
| Micro subacute infarctions regardless of age | CALM3 | Amyloid | Astrocyte | Ast.3 | 0.006513 | 0.7248505 | 0.008659 | 0.008 | 0.82058 | 2.00E-06 | 0.01044 | 8.00E-03 | 0.8292 | 2.00E-06 |
| Micro subacute infarctions regardless of age | CALM3 | Amyloid | Astrocyte | Ast.5 | 0.02911 | 0.0178496 | 0.011751 | 2.00E-06 | 1.34899 | 2.00E-06 | 0.00864 | 2.00E-06 | 1.3607 | 2.00E-06 |
| Micro subacute infarctions regardless of age | CALM3 | Amyloid | Oligodendrocytes | Oli.2 | 0.024064 | 0.0687984 | -0.003319 | 2.00E-06 | 0.59095 | 2.00E-06 | -0.00565 | 2.00E-06 | 0.5876 | 2.00E-06 |
| Micro subacute infarctions regardless of age | CALM3 | Amyloid | Oligodendrocytes | Oli.4 | -0.020698 | 0.0002835 | 0.013357 | 2.00E-06 | -1.35509 | 2.00E-06 | -0.00995 | 2.00E-06 | -1.3417 | 2.00E-06 |
| Micro subacute infarctions regardless of age | CALM3 | Amyloid | Oligodendrocytes | Oli.8 | -0.058259 | 0.0139395 | 0.011153 | 2.00E-06 | 0.66123 | 2.00E-06 | 0.01659 | 2.00E-06 | 0.6724 | 2.00E-06 |
| Micro subacute infarctions regardless of age | CALM3 | Tau | Astrocyte | Ast.2 | -0.021953 | 2.51E-08 | -0.037485 | 2.00E-06 | -1.64074 | 2.00E-06 | 0.02234 | 2.00E-06 | -1.6782 | 2.00E-06 |
| Micro subacute infarctions regardless of age | CALM3 | Tau | Astrocyte | Ast.3 | 0.006513 | 0.7248505 | 0.014527 | 0.008 | 0.20492 | 0.012 | 0.0662 | 1.60E-02 | 0.2194 | 0.008 |
| Micro subacute infarctions regardless of age | CALM3 | Tau | Astrocyte | Ast.5 | 0.02911 | 0.0178496 | 0.023844 | 2.00E-06 | 1.13742 | 2.00E-06 | 0.02053 | 2.00E-06 | 1.1613 | 2.00E-06 |
| Micro subacute infarctions regardless of age | CALM3 | Tau | Astrocyte | Ast.7 | -0.201201 | 1.70E-06 | 0.082473 | 0.024 | -2.27203 | 0.016 | -0.03767 | 4.40E-02 | -2.1896 | 0.02 |
| Micro subacute infarctions regardless of age | CALM3 | Tau | Astrocyte | Ast.8 | 0.068868 | 0.1961649 | 0.295164 | 2.00E-06 | -7.40494 | 2.00E-06 | -0.04152 | 2.00E-06 | -7.1098 | 2.00E-06 |
| Micro subacute infarctions regardless of age | CALM3 | Tau | Astrocyte | Ast.9 | 0.274467 | 4.65E-24 | 0.044334 | 0.004 | -6.54558 | 2.00E-06 | -0.00682 | 4.00E-03 | -6.5012 | 2.00E-06 |
| Micro subacute infarctions regardless of age | CALM3 | Tau | Oligodendrocytes | Oli.1 | -0.029595 | 0.0716711 | 0.009342 | 0.028 | -0.38391 | 0.008 | -0.02494 | 3.60E-02 | -0.3746 | 0.008 |
| Micro subacute infarctions regardless of age | CALM3 | Tau | Oligodendrocytes | Oli.8 | -0.058259 | 0.0139395 | 0.011871 | 0.004 | -0.88553 | 2.00E-06 | -0.01359 | 4.00E-03 | -0.8737 | 2.00E-06 |
| Micro Infarctions in Subcortex regardless of age | CALM3 | Amyloid | Astrocyte | Ast.2 | -0.021953 | 2.51E-08 | 0.028711 | 0.004 | -0.93361 | 2.00E-06 | -0.03173 | 4.00E-03 | -0.9049 | 2.00E-06 |
| Micro Infarctions in Subcortex regardless of age | CALM3 | Amyloid | Astrocyte | Ast.3 | 0.006513 | 0.7248505 | -0.006654 | 0.032 | -0.66331 | 2.00E-06 | 0.00993 | 3.20E-02 | -0.67 | 2.00E-06 |
| Micro Infarctions in Subcortex regardless of age | CALM3 | Amyloid | Astrocyte | Ast.5 | 0.02911 | 0.0178496 | 0.023231 | 2.00E-06 | 1.41788 | 2.00E-06 | 0.01612 | 2.00E-06 | 1.4411 | 2.00E-06 |
| Micro Infarctions in Subcortex regardless of age | CALM3 | Amyloid | Astrocyte | Ast.6 | -0.079942 | 9.65E-05 | 0.031556 | 2.00E-06 | -1.4114 | 2.00E-06 | -0.02287 | 2.00E-06 | -1.3798 | 2.00E-06 |
| Micro Infarctions in Subcortex regardless of age | CALM3 | Amyloid | Oligodendrocytes | Oli.2 | 0.024064 | 0.0687984 | -0.003419 | 2.00E-06 | -0.6094 | 2.00E-06 | 0.00558 | 2.00E-06 | -0.6128 | 2.00E-06 |
| Micro Infarctions in Subcortex regardless of age | CALM3 | Amyloid | Oligodendrocytes | Oli.3 | -0.032296 | 0.1738721 | -0.016224 | 2.00E-06 | -0.05449 | 0.68 | 0.22944 | 0.604 | -0.0707 | 0.604 |

| | | | | | | | | | | | | | | |
|---|---|---|---|---|---|---|---|---|---|---|---|---|---|---|
| Micro Infarctions in Subcortex regardless of age | CALM3 | Amyloid | Oligodendrocytes | Oli.4 | -0.020698 | 0.0002835 | -0.008893 | 2.00E-06 | 1.1044 | 2.00E-06 | -0.00812 | 2.00E-06 | 1.0955 | 2.00E-06 |
| Micro Infarctions in Subcortex regardless of age | CALM3 | Amyloid | Oligodendrocytes | Oli.11 | 0.001636 | 0.8503092 | -0.001742 | 0.008 | -0.1559 | 2.00E-06 | 0.01105 | 8.00E-03 | -0.1576 | 2.00E-06 |
| Micro Infarctions in Subcortex regardless of age | CALM3 | Tau | Astrocyte | Ast.2 | -0.021953 | 2.51E-08 | -0.019692 | 0.004 | -1.4144 | 2.00E-06 | 0.01373 | 4.00E-03 | -1.4341 | 2.00E-06 |
| Micro Infarctions in Subcortex regardless of age | CALM3 | Tau | Astrocyte | Ast.3 | 0.006513 | 0.7248505 | -0.010974 | 0.032 | -1.01489 | 2.00E-06 | 0.0107 | 3.20E-02 | -1.0259 | 2.00E-06 |
| Micro Infarctions in Subcortex regardless of age | CALM3 | Tau | Astrocyte | Ast.5 | 0.02911 | 0.0178496 | 0.048366 | 2.00E-06 | 1.99091 | 2.00E-06 | 0.02372 | 2.00E-06 | 2.0393 | 2.00E-06 |
| Micro Infarctions in Subcortex regardless of age | CALM3 | Tau | Astrocyte | Ast.9 | 0.274467 | 4.65E-24 | 0.088729 | 2.00E-06 | -0.64453 | 2.00E-06 | -0.15964 | 2.00E-06 | -0.5558 | 2.00E-06 |
| Micro Infarctions in Subcortex regardless of age | CALM3 | Tau | Oligodendrocytes | Oli.3 | -0.032296 | 0.1738721 | -0.018884 | 0.008 | 0.64673 | 2.00E-06 | -0.03008 | 8.00E-03 | 0.6278 | 2.00E-06 |
| Micro Infarctions in Subcortex regardless of age | CALM3 | Tau | Oligodendrocytes | Oli.11 | 0.001636 | 0.8503092 | -0.002366 | 0.008 | 0.58288 | 2.00E-06 | -0.00408 | 8.00E-03 | 0.5805 | 2.00E-06 |
| Acute Infarctions in Cortex regardless of size | CALM3 | Amyloid | Astrocyte | Ast.1 | 0.009976 | 0.1772914 | -0.006534 | 0.024 | -0.29851 | 2.00E-06 | 0.02142 | 2.40E-02 | -0.305 | 2.00E-06 |
| Acute Infarctions in Cortex regardless of size | CALM3 | Amyloid | Astrocyte | Ast.2 | -0.021953 | 2.51E-08 | 0.281398 | 0.032 | 0.42872 | 0.484 | 0.39627 | 0.272 | 0.7101 | 0.264 |
| Acute Infarctions in Cortex regardless of size | CALM3 | Amyloid | Astrocyte | Ast.5 | 0.02911 | 0.0178496 | -0.018417 | 2.00E-06 | 1.53861 | 2.00E-06 | -0.01212 | 2.00E-06 | 1.5202 | 2.00E-06 |
| Acute Infarctions in Cortex regardless of size | CALM3 | Amyloid | Astrocyte | Ast.6 | -0.079942 | 9.65E-05 | 0.018394 | 2.00E-06 | -2.93441 | 2.00E-06 | -0.00631 | 2.00E-06 | -2.916 | 2.00E-06 |
| Acute Infarctions in Cortex regardless of size | CALM3 | Amyloid | Oligodendrocytes | Oli.3 | -0.032296 | 0.1738721 | -0.026593 | 0.012 | -1.17925 | 2.00E-06 | 0.02205 | 1.20E-02 | -1.2058 | 2.00E-06 |
| Acute Infarctions in Cortex regardless of size | CALM3 | Amyloid | Oligodendrocytes | Oli.4 | -0.020698 | 0.0002835 | 0.023133 | 2.00E-06 | -3.66489 | 2.00E-06 | -0.00635 | 2.00E-06 | -3.6418 | 2.00E-06 |
| Acute Infarctions in Cortex regardless of size | CALM3 | Amyloid | Oligodendrocytes | Oli.6 | 0.018406 | 0.2704794 | 0.007284 | 0.048 | -0.6386 | 2.00E-06 | -0.01154 | 4.80E-02 | -0.6313 | 2.00E-06 |
| Acute Infarctions in Cortex regardless of size | CALM3 | Amyloid | Oligodendrocytes | Oli.8 | -0.058259 | 0.0139395 | 0.013551 | 0.008 | -0.88165 | 2.00E-06 | -0.01561 | 8.00E-03 | -0.8681 | 2.00E-06 |
| Acute Infarctions in Cortex regardless of size | CALM3 | Amyloid | Oligodendrocytes | Oli.9 | -0.051595 | 0.0102126 | -0.020682 | 0.016 | -0.3946 | 0.072 | 0.0498 | 6.80E-02 | -0.4153 | 0.052 |
| Acute Infarctions in Cortex regardless of size | CALM3 | Amyloid | Oligodendrocytes | Oli.10 | 0.004192 | 0.4764373 | 0.004325 | 0.016 | -1.00427 | 2.00E-06 | -0.00433 | 1.60E-02 | -0.9999 | 2.00E-06 |
| Acute Infarctions in Cortex regardless of size | CALM3 | Amyloid | Oligodendrocytes | Oli.11 | 0.001636 | 0.8503092 | -0.005192 | 0.004 | -0.43685 | 2.00E-06 | 0.01174 | 4.00E-03 | -0.442 | 2.00E-06 |
| Acute Infarctions in Cortex regardless of size | CALM3 | Tau | Astrocyte | Ast.1 | 0.009976 | 0.1772914 | -0.008361 | 0.024 | -0.94893 | 2.00E-06 | 0.00873 | 2.40E-02 | -0.9573 | 2.00E-06 |
| Acute Infarctions in Cortex regardless of size | CALM3 | Tau | Astrocyte | Ast.2 | -0.021953 | 2.51E-08 | -0.203352 | 0.032 | -0.7415 | 0.156 | 0.21522 | 8.80E-02 | -0.9448 | 0.056 |
| Acute Infarctions in Cortex regardless of size | CALM3 | Tau | Astrocyte | Ast.5 | 0.02911 | 0.0178496 | -0.03514 | 2.00E-06 | 1.78028 | 2.00E-06 | -0.02014 | 2.00E-06 | 1.7451 | 2.00E-06 |
| Acute Infarctions in Cortex regardless of size | CALM3 | Tau | Oligodendrocytes | Oli.1 | -0.029595 | 0.0716711 | 0.015492 | 0.024 | -0.99428 | 2.00E-06 | -0.01583 | 2.40E-02 | -0.9788 | 2.00E-06 |
| Acute Infarctions in Cortex regardless of size | CALM3 | Tau | Oligodendrocytes | Oli.3 | -0.032296 | 0.1738721 | -0.028958 | 0.02 | -1.57774 | 2.00E-06 | 0.01802 | 0.02 | -1.6067 | 2.00E-06 |
| Acute Infarctions in Cortex regardless of size | CALM3 | Tau | Oligodendrocytes | Oli.8 | -0.058259 | 0.0139395 | 0.013241 | 0.012 | -1.40134 | 2.00E-06 | -0.00954 | 1.20E-02 | -1.3881 | 2.00E-06 |
| Acute Infarctions in Cortex regardless of size | CALM3 | Tau | Oligodendrocytes | Oli.10 | 0.004192 | 0.4764373 | 0.005728 | 0.048 | -1.45519 | 2.00E-06 | -0.00395 | 4.80E-02 | -1.4495 | 2.00E-06 |
| Acute Infarctions in Cortex regardless of size | CALM3 | Tau | Oligodendrocytes | Oli.11 | 0.001636 | 0.8503092 | -0.006543 | 0.004 | -1.69324 | 2.00E-06 | 0.00385 | 4.00E-03 | -1.6998 | 2.00E-06 |
| Acute Infarctions in Subcortex regardless of size | CALM3 | Amyloid | Astrocyte | Ast.3 | 0.006513 | 0.7248505 | -0.01787 | 0.028 | -1.34338 | 2.00E-06 | 0.01313 | 2.80E-02 | -1.3613 | 2.00E-06 |
| Acute Infarctions in Subcortex regardless of size | CALM3 | Amyloid | Astrocyte | Ast.5 | 0.02911 | 0.0178496 | 0.023631 | 2.00E-06 | 2.53787 | 2.00E-06 | 0.00923 | 2.00E-06 | 2.5615 | 2.00E-06 |
| Acute Infarctions in Subcortex regardless of size | CALM3 | Amyloid | Astrocyte | Ast.6 | -0.079942 | 9.65E-05 | 0.018123 | 0.012 | -0.20237 | 0.108 | -0.09836 | 0.148 | -0.1842 | 0.136 |
| Acute Infarctions in Subcortex regardless of size | CALM3 | Tau | Astrocyte | Ast.3 | 0.006513 | 0.7248505 | -0.029556 | 0.028 | -1.5279 | 2.00E-06 | 0.01898 | 2.80E-02 | -1.5575 | 2.00E-06 |
| Acute Infarctions in Subcortex regardless of size | CALM3 | Tau | Astrocyte | Ast.5 | 0.02911 | 0.0178496 | 0.047121 | 2.00E-06 | 3.65945 | 2.00E-06 | 0.01271 | 2.00E-06 | 3.7066 | 2.00E-06 |
| Acute Infarctions in Subcortex regardless of size | CALM3 | Tau | Oligodendrocytes | Oli.10 | 0.004192 | 0.4764373 | 0.006022 | 0.044 | -2.35002 | 2.00E-06 | -0.00257 | 4.40E-02 | -2.344 | 2.00E-06 |
| Acute Infarctions regardless of size/location | CALM3 | Amyloid | Astrocyte | Ast.1 | 0.009976 | 0.1772914 | -0.006143 | 0.004 | -0.35841 | 2.00E-06 | 0.01685 | 4.00E-03 | -0.3645 | 2.00E-06 |

| | | | | | | | | | | | | | | |
|---|---|---|---|---|---|---|---|---|---|---|---|---|---|---|
| Acute Infarctions regardless of size/location | CALM3 | Amyloid | Astrocyte | Ast.2 | -0.021953 | 2.51E-08 | -0.140984 | 2.00E-06 | -3.85267 | 2.00E-06 | 0.0353 | 2.00E-06 | -3.9936 | 2.00E-06 |
| Acute Infarctions regardless of size/location | CALM3 | Amyloid | Astrocyte | Ast.3 | 0.006513 | 0.7248505 | -0.011204 | 0.004 | -0.02091 | 0.812 | 0.34886 | 0.736 | -0.0321 | 0.732 |
| Acute Infarctions regardless of size/location | CALM3 | Amyloid | Astrocyte | Ast.6 | -0.079942 | 9.65E-05 | 0.020389 | 2.00E-06 | -1.54228 | 2.00E-06 | -0.0134 | 2.00E-06 | -1.5219 | 2.00E-06 |
| Acute Infarctions regardless of size/location | CALM3 | Amyloid | Oligodendrocytes | Oli.3 | -0.032296 | 0.1738721 | -0.023313 | 0.024 | -0.65271 | 2.00E-06 | 0.03449 | 2.40E-02 | -0.676 | 2.00E-06 |
| Acute Infarctions regardless of size/location | CALM3 | Amyloid | Oligodendrocytes | Oli.4 | -0.020698 | 0.0002835 | 0.025467 | 2.00E-06 | -3.58659 | 2.00E-06 | -0.00715 | 2.00E-06 | -3.5611 | 2.00E-06 |
| Acute Infarctions regardless of size/location | CALM3 | Amyloid | Oligodendrocytes | Oli.8 | -0.058259 | 0.0139395 | 0.010067 | 0.02 | 0.1961 | 0.08 | 0.04883 | 7.60E-02 | 0.2062 | 0.056 |
| Acute Infarctions regardless of size/location | CALM3 | Amyloid | Oligodendrocytes | Oli.10 | 0.004192 | 0.4764373 | 0.003539 | 0.028 | 0.24366 | 2.00E-06 | 0.01432 | 2.80E-02 | 0.2472 | 2.00E-06 |
| Acute Infarctions regardless of size/location | CALM3 | Amyloid | Oligodendrocytes | Oli.11 | 0.001636 | 0.8503092 | -0.003347 | 2.00E-06 | -0.28976 | 2.00E-06 | 0.01142 | 2.00E-06 | -0.2931 | 2.00E-06 |
| Acute Infarctions regardless of size/location | CALM3 | Tau | Astrocyte | Ast.1 | 0.009976 | 0.1772914 | -0.007915 | 0.004 | -0.26916 | 2.00E-06 | 0.02857 | 4.00E-03 | -0.2771 | 2.00E-06 |
| Acute Infarctions regardless of size/location | CALM3 | Tau | Astrocyte | Ast.2 | -0.021953 | 2.51E-08 | 0.121813 | 2.00E-06 | -3.84565 | 2.00E-06 | -0.03271 | 2.00E-06 | -3.7238 | 2.00E-06 |
| Acute Infarctions regardless of size/location | CALM3 | Tau | Astrocyte | Ast.3 | 0.006513 | 0.7248505 | -0.018253 | 0.004 | -1.26815 | 2.00E-06 | 0.01419 | 4.00E-03 | -1.2864 | 2.00E-06 |
| Acute Infarctions regardless of size/location | CALM3 | Tau | Oligodendrocytes | Oli.3 | -0.032296 | 0.1738721 | -0.024684 | 0.032 | -1.59613 | 2.00E-06 | 0.01523 | 3.20E-02 | -1.6208 | 2.00E-06 |
| Acute Infarctions regardless of size/location | CALM3 | Tau | Oligodendrocytes | Oli.8 | -0.058259 | 0.0139395 | 0.010264 | 0.024 | -1.67657 | 2.00E-06 | -0.00616 | 2.40E-02 | -1.6663 | 2.00E-06 |
| Acute Infarctions regardless of size/location | CALM3 | Tau | Oligodendrocytes | Oli.10 | 0.004192 | 0.4764373 | 0.006544 | 0.032 | -1.99048 | 2.00E-06 | -0.0033 | 3.20E-02 | -1.9839 | 2.00E-06 |
| Acute Infarctions regardless of size/location | CALM3 | Tau | Oligodendrocytes | Oli.11 | 0.001636 | 0.8503092 | -0.004308 | 2.00E-06 | -0.8285 | 2.00E-06 | 0.00517 | 2.00E-06 | -0.8328 | 2.00E-06 |
| Chronic Infarctions in Brainstem regardless of size | CALM3 | Amyloid | Astrocyte | Ast.2 | -0.021953 | 2.51E-08 | 0.140238 | 2.00E-06 | 5.16053 | 2.00E-06 | 0.02646 | 2.00E-06 | 5.3008 | 2.00E-06 |
| Chronic Infarctions in Brainstem regardless of size | CALM3 | Amyloid | Astrocyte | Ast.5 | 0.02911 | 0.0178496 | 0.036054 | 2.00E-06 | 0.51179 | 2.00E-06 | 0.06581 | 2.00E-06 | 0.5478 | 2.00E-06 |
| Chronic Infarctions in Brainstem regardless of size | CALM3 | Amyloid | Oligodendrocytes | Oli.2 | 0.024064 | 0.0687984 | -0.006524 | 2.00E-06 | -0.47593 | 2.00E-06 | 0.01352 | 2.00E-06 | -0.4824 | 2.00E-06 |
| Chronic Infarctions in Brainstem regardless of size | CALM3 | Amyloid | Oligodendrocytes | Oli.4 | -0.020698 | 0.0002835 | 0.05376 | 0.004 | 3.82643 | 2.00E-06 | 0.01386 | 4.00E-03 | 3.8802 | 2.00E-06 |
| Chronic Infarctions in Brainstem regardless of size | CALM3 | Amyloid | Oligodendrocytes | Oli.8 | -0.058259 | 0.0139395 | -0.020914 | 0.004 | -1.08865 | 2.00E-06 | 0.01885 | 4.00E-03 | -1.1096 | 2.00E-06 |
| Chronic Infarctions in Brainstem regardless of size | CALM3 | Amyloid | Oligodendrocytes | Oli.10 | 0.004192 | 0.4764373 | 0.003587 | 0.048 | 1.01455 | 2.00E-06 | 0.00352 | 4.80E-02 | 1.0181 | 2.00E-06 |
| Chronic Infarctions in Brainstem regardless of size | CALM3 | Amyloid | Oligodendrocytes | Oli.11 | 0.001636 | 0.8503092 | 0.003595 | 2.00E-06 | -0.89726 | 2.00E-06 | -0.00402 | 2.00E-06 | -0.8937 | 2.00E-06 |
| Chronic Infarctions in Brainstem regardless of size | CALM3 | Amyloid | Oligodendrocytes | Oli.12 | -0.013786 | 0.2452934 | -0.020459 | 2.00E-06 | -1.00881 | 2.00E-06 | 0.01988 | 2.00E-06 | -1.0293 | 2.00E-06 |
| Chronic Infarctions in Brainstem regardless of size | CALM3 | Tau | Astrocyte | Ast.2 | -0.021953 | 2.51E-08 | -0.118626 | 2.00E-06 | 0.08933 | 0.332 | 4.04888 | 0.692 | -0.0293 | 0.692 |
| Chronic Infarctions in Brainstem regardless of size | CALM3 | Tau | Astrocyte | Ast.5 | 0.02911 | 0.0178496 | 0.070081 | 2.00E-06 | 1.50341 | 2.00E-06 | 0.04454 | 2.00E-06 | 1.5735 | 2.00E-06 |
| Chronic Infarctions in Brainstem regardless of size | CALM3 | Tau | Oligodendrocytes | Oli.8 | -0.058259 | 0.0139395 | -0.020138 | 0.008 | -0.9706 | 2.00E-06 | 0.02033 | 8.00E-03 | -0.9907 | 2.00E-06 |
| Chronic Infarctions in Brainstem regardless of size | CALM3 | Tau | Oligodendrocytes | Oli.11 | 0.001636 | 0.8503092 | 0.004314 | 2.00E-06 | 1.28655 | 2.00E-06 | 0.00334 | 2.00E-06 | 1.2909 | 2.00E-06 |
| Chronic Infarctions in Cortex regardless of size | CALM3 | Amyloid | Astrocyte | Ast.1 | 0.009976 | 0.1772914 | 0.009166 | 2.00E-06 | 0.65258 | 2.00E-06 | 0.01385 | 2.00E-06 | 0.6617 | 2.00E-06 |
| Chronic Infarctions in Cortex regardless of size | CALM3 | Amyloid | Astrocyte | Ast.3 | 0.006513 | 0.7248505 | 0.012699 | 2.00E-06 | 0.71363 | 2.00E-06 | 0.01748 | 2.00E-06 | 0.7263 | 2.00E-06 |
| Chronic Infarctions in Cortex regardless of size | CALM3 | Amyloid | Oligodendrocytes | Oli.8 | -0.058259 | 0.0139395 | 0.008312 | 0.016 | 0.87778 | 2.00E-06 | 0.00938 | 1.60E-02 | 0.8861 | 2.00E-06 |
| Chronic Infarctions in Cortex regardless of size | CALM3 | Amyloid | Oligodendrocytes | Oli.13 | -0.00402 | 0.7758131 | 0.005943 | 0.02 | -0.59364 | 2.00E-06 | -0.01011 | 0.02 | -0.5877 | 2.00E-06 |
| Chronic Infarctions in Cortex regardless of size | CALM3 | Tau | Astrocyte | Ast.1 | 0.009976 | 0.1772914 | 0.012333 | 2.00E-06 | -0.06046 | 0.2 | -0.25626 | 0.3 | -0.0481 | 0.3 |
| Chronic Infarctions in Cortex regardless of size | CALM3 | Tau | Astrocyte | Ast.3 | 0.006513 | 0.7248505 | 0.021268 | 2.00E-06 | 0.63738 | 2.00E-06 | 0.03229 | 2.00E-06 | 0.6587 | 2.00E-06 |
| Chronic Infarctions in Cortex regardless of size | CALM3 | Tau | Astrocyte | Ast.8 | 0.068868 | 0.1961649 | 0.218632 | 2.00E-06 | -6.58919 | 2.00E-06 | -0.03432 | 2.00E-06 | -6.3706 | 2.00E-06 |

| | | | | | | | | | | | | | | |
|---|---|---|---|---|---|---|---|---|---|---|---|---|---|---|
| Chronic Infarctions in Cortex regardless of size | CALM3 | Tau | Oligodendrocytes | Oli.1 | -0.029595 | 0.0716711 | 0.012483 | 0.02 | -0.12232 | 0.42 | -0.11365 | 0.5 | -0.1098 | 0.48 |
| Chronic Infarctions in Cortex regardless of size | CALM3 | Tau | Oligodendrocytes | Oli.8 | -0.058259 | 0.0139395 | 0.008688 | 0.02 | -0.47205 | 2.00E-06 | -0.01875 | 0.02 | -0.4634 | 2.00E-06 |
| Chronic Infarctions in Subcortex regardless of size | CALM3 | Amyloid | Astrocyte | Ast.1 | 0.009976 | 0.1772914 | -0.005909 | 2.00E-06 | 0.02132 | 0.508 | -0.38335 | 0.644 | 0.0154 | 0.644 |
| Chronic Infarctions in Subcortex regardless of size | CALM3 | Amyloid | Astrocyte | Ast.5 | 0.02911 | 0.0178496 | -0.011881 | 2.00E-06 | 1.13394 | 2.00E-06 | -0.01059 | 2.00E-06 | 1.1221 | 2.00E-06 |
| Chronic Infarctions in Subcortex regardless of size | CALM3 | Amyloid | Astrocyte | Ast.6 | -0.079942 | 9.65E-05 | -0.005179 | 0.036 | -1.12969 | 2.00E-06 | 0.00456 | 3.60E-02 | -1.1349 | 2.00E-06 |
| Chronic Infarctions in Subcortex regardless of size | CALM3 | Amyloid | Astrocyte | Ast.7 | -0.201201 | 1.70E-06 | 0.037111 | 0.028 | -1.65546 | 2.00E-06 | -0.02293 | 2.80E-02 | -1.6183 | 2.00E-06 |
| Chronic Infarctions in Subcortex regardless of size | CALM3 | Amyloid | Oligodendrocytes | Oli.2 | 0.024064 | 0.0687984 | -0.002337 | 0.012 | -0.10631 | 0.044 | 0.02151 | 5.20E-02 | -0.1086 | 0.04 |
| Chronic Infarctions in Subcortex regardless of size | CALM3 | Amyloid | Oligodendrocytes | Oli.9 | -0.051595 | 0.0102126 | 0.006713 | 0.032 | -0.28373 | 0.008 | -0.02423 | 4.40E-02 | -0.277 | 0.012 |
| Chronic Infarctions in Subcortex regardless of size | CALM3 | Tau | Astrocyte | Ast.1 | 0.009976 | 0.1772914 | -0.007492 | 2.00E-06 | -0.34904 | 2.00E-06 | 0.02101 | 2.00E-06 | -0.3565 | 2.00E-06 |
| Chronic Infarctions in Subcortex regardless of size | CALM3 | Tau | Astrocyte | Ast.5 | 0.02911 | 0.0178496 | -0.022797 | 2.00E-06 | 1.64654 | 2.00E-06 | -0.01404 | 2.00E-06 | 1.6237 | 2.00E-06 |
| Chronic Infarctions in Subcortex regardless of size | CALM3 | Tau | Astrocyte | Ast.10 | 0.110275 | 2.66E-06 | -0.048658 | 2.00E-06 | 5.80734 | 2.00E-06 | -0.00845 | 2.00E-06 | 5.7587 | 2.00E-06 |
| Chronic infarctions regardless of size/location | CALM3 | Amyloid | Astrocyte | Ast.1 | 0.009976 | 0.1772914 | 0.003423 | 0.008 | 0.18426 | 2.00E-06 | 0.01824 | 8.00E-03 | 0.1877 | 2.00E-06 |
| Chronic infarctions regardless of size/location | CALM3 | Amyloid | Astrocyte | Ast.2 | -0.021953 | 2.51E-08 | -0.026456 | 2.00E-06 | 1.70284 | 2.00E-06 | -0.01578 | 2.00E-06 | 1.6764 | 2.00E-06 |
| Chronic infarctions regardless of size/location | CALM3 | Amyloid | Astrocyte | Ast.5 | 0.02911 | 0.0178496 | -0.008704 | 2.00E-06 | 1.03581 | 2.00E-06 | -0.00847 | 2.00E-06 | 1.0271 | 2.00E-06 |
| Chronic infarctions regardless of size/location | CALM3 | Amyloid | Astrocyte | Ast.7 | -0.201201 | 1.70E-06 | 0.036348 | 0.02 | -1.83353 | 2.00E-06 | -0.02023 | 0.02 | -1.7972 | 2.00E-06 |
| Chronic infarctions regardless of size/location | CALM3 | Amyloid | Astrocyte | Ast.8 | 0.068868 | 0.1961649 | -0.070323 | 2.00E-06 | -1.32788 | 2.00E-06 | 0.0503 | 2.00E-06 | -1.3982 | 2.00E-06 |
| Chronic infarctions regardless of size/location | CALM3 | Amyloid | Oligodendrocytes | Oli.3 | -0.032296 | 0.1738721 | 0.0106 | 0.004 | 0.48134 | 2.00E-06 | 0.02155 | 4.00E-03 | 0.4919 | 2.00E-06 |
| Chronic infarctions regardless of size/location | CALM3 | Amyloid | Oligodendrocytes | Oli.4 | -0.020698 | 0.0002835 | -0.004087 | 0.016 | 2.98542 | 2.00E-06 | -0.00137 | 1.60E-02 | 2.9813 | 2.00E-06 |
| Chronic infarctions regardless of size/location | CALM3 | Amyloid | Oligodendrocytes | Oli.8 | -0.058259 | 0.0139395 | 0.00928 | 2.00E-06 | 0.34798 | 2.00E-06 | 0.02598 | 2.00E-06 | 0.3573 | 2.00E-06 |
| Chronic infarctions regardless of size/location | CALM3 | Amyloid | Oligodendrocytes | Oli.9 | -0.051595 | 0.0102126 | 0.007333 | 0.016 | -0.13124 | 0.128 | -0.05918 | 0.148 | -0.1239 | 0.132 |
| Chronic infarctions regardless of size/location | CALM3 | Amyloid | Oligodendrocytes | Oli.10 | 0.004192 | 0.4764373 | -0.001666 | 0.016 | 0.63884 | 2.00E-06 | -0.00262 | 1.60E-02 | 0.6372 | 2.00E-06 |
| Chronic infarctions regardless of size/location | CALM3 | Amyloid | Oligodendrocytes | Oli.11 | 0.001636 | 0.8503092 | 0.001222 | 0.028 | -0.04369 | 0.236 | -0.02876 | 0.272 | -0.0425 | 0.244 |
| Chronic infarctions regardless of size/location | CALM3 | Amyloid | Oligodendrocytes | Oli.12 | -0.013786 | 0.2452934 | 0.003899 | 0.028 | 0.09557 | 0.072 | 0.0392 | 0.08 | 0.0995 | 0.052 |
| Chronic infarctions regardless of size/location | CALM3 | Amyloid | Oligodendrocytes | Oli.13 | -0.00402 | 0.7758131 | 0.003798 | 0.02 | -0.70986 | 2.00E-06 | -0.00538 | 0.02 | -0.7061 | 2.00E-06 |
| Chronic infarctions regardless of size/location | CALM3 | Tau | Astrocyte | Ast.1 | 0.009976 | 0.1772914 | 0.004424 | 0.008 | 0.0162 | 0.668 | 0.21447 | 0.564 | 0.0206 | 0.572 |
| Chronic infarctions regardless of size/location | CALM3 | Tau | Astrocyte | Ast.2 | -0.021953 | 2.51E-08 | 0.015692 | 2.00E-06 | 3.43929 | 2.00E-06 | 0.00454 | 2.00E-06 | 3.455 | 2.00E-06 |
| Chronic infarctions regardless of size/location | CALM3 | Tau | Astrocyte | Ast.5 | 0.02911 | 0.0178496 | -0.016747 | 2.00E-06 | 1.40951 | 2.00E-06 | -0.01202 | 2.00E-06 | 1.3928 | 2.00E-06 |
| Chronic infarctions regardless of size/location | CALM3 | Tau | Astrocyte | Ast.9 | 0.274467 | 4.65E-24 | 0.05253 | 0.004 | 1.79401 | 2.00E-06 | 0.02845 | 4.00E-03 | 1.8465 | 2.00E-06 |
| Chronic infarctions regardless of size/location | CALM3 | Tau | Astrocyte | Ast.10 | 0.110275 | 2.66E-06 | -0.026666 | 0.008 | 4.68205 | 2.00E-06 | -0.00573 | 8.00E-03 | 4.6554 | 2.00E-06 |
| Chronic infarctions regardless of size/location | CALM3 | Tau | Oligodendrocytes | Oli.1 | -0.029595 | 0.0716711 | 0.010962 | 0.044 | 1.19702 | 2.00E-06 | 0.00907 | 4.40E-02 | 1.208 | 2.00E-06 |
| Chronic infarctions regardless of size/location | CALM3 | Tau | Oligodendrocytes | Oli.3 | -0.032296 | 0.1738721 | 0.010977 | 0.024 | 1.21927 | 2.00E-06 | 0.00892 | 2.40E-02 | 1.2302 | 2.00E-06 |
| Chronic infarctions regardless of size/location | CALM3 | Tau | Oligodendrocytes | Oli.8 | -0.058259 | 0.0139395 | 0.009117 | 0.004 | 0.07789 | 0.468 | 0.10478 | 0.42 | 0.087 | 0.416 |
| Chronic infarctions regardless of size/location | CALM3 | Tau | Oligodendrocytes | Oli.10 | 0.004192 | 0.4764373 | -0.002273 | 0.036 | 1.08557 | 2.00E-06 | -0.0021 | 3.60E-02 | 1.0833 | 2.00E-06 |
| Chronic infarctions regardless of size/location | CALM3 | Tau | Oligodendrocytes | Oli.11 | 0.001636 | 0.8503092 | 0.001574 | 0.028 | 0.22189 | 2.00E-06 | 0.00704 | 2.80E-02 | 0.2235 | 2.00E-06 |

| | | | | | | | | | | | | | | |
|---|---|---|---|---|---|---|---|---|---|---|---|---|---|---|
| Subacute Infarctions in Brainstem regardless of si | CALM3 | Amyloid | Astrocyte | Ast.1 | 0.009976 | 0.1772914 | -0.008283 | 0.024 | -1.15967 | 2.00E-06 | 0.00709 | 2.40E-02 | -1.168 | 2.00E-06 |
| Subacute Infarctions in Brainstem regardless of si | CALM3 | Amyloid | Astrocyte | Ast.3 | 0.006513 | 0.7248505 | -0.027666 | 2.00E-06 | -0.98941 | 2.00E-06 | 0.0272 | 2.00E-06 | -1.0171 | 2.00E-06 |
| Subacute Infarctions in Brainstem regardless of si | CALM3 | Amyloid | Oligodendrocytes | Oli.8 | -0.058259 | 0.0139395 | -0.039426 | 2.00E-06 | -0.54962 | 2.00E-06 | 0.06693 | 2.00E-06 | -0.589 | 2.00E-06 |
| Subacute Infarctions in Brainstem regardless of si | CALM3 | Amyloid | Oligodendrocytes | Oli.10 | 0.004192 | 0.4764373 | 0.011068 | 0.016 | -0.73157 | 2.00E-06 | -0.01536 | 1.60E-02 | -0.7205 | 2.00E-06 |
| Subacute Infarctions in Brainstem regardless of si | CALM3 | Tau | Astrocyte | Ast.1 | 0.009976 | 0.1772914 | -0.010683 | 0.024 | -0.92372 | 2.00E-06 | 0.01143 | 2.40E-02 | -0.9344 | 2.00E-06 |
| Subacute Infarctions in Brainstem regardless of si | CALM3 | Tau | Astrocyte | Ast.3 | 0.006513 | 0.7248505 | -0.045516 | 2.00E-06 | -1.80529 | 2.00E-06 | 0.02459 | 2.00E-06 | -1.8508 | 2.00E-06 |
| Subacute Infarctions in Brainstem regardless of si | CALM3 | Tau | Oligodendrocytes | Oli.1 | -0.029595 | 0.0716711 | -0.041651 | 0.028 | -2.60115 | 2.00E-06 | 0.01576 | 2.80E-02 | -2.6428 | 2.00E-06 |
| Subacute Infarctions in Brainstem regardless of si | CALM3 | Tau | Oligodendrocytes | Oli.8 | -0.058259 | 0.0139395 | -0.037867 | 0.004 | -0.5179 | 0.108 | 0.06813 | 0.08 | -0.5558 | 0.076 |
| Subacute Infarctions in Cortex regardless of size | CALM3 | Amyloid | Astrocyte | Ast.1 | 0.009976 | 0.1772914 | 0.006615 | 0.004 | 1.09647 | 2.00E-06 | 0.006 | 4.00E-03 | 1.1031 | 2.00E-06 |
| Subacute Infarctions in Cortex regardless of size | CALM3 | Amyloid | Astrocyte | Ast.2 | -0.021953 | 2.51E-08 | 0.099739 | 2.00E-06 | 4.73167 | 2.00E-06 | 0.02064 | 2.00E-06 | 4.8314 | 2.00E-06 |
| Subacute Infarctions in Cortex regardless of size | CALM3 | Amyloid | Astrocyte | Ast.3 | 0.006513 | 0.7248505 | 0.015405 | 2.00E-06 | 1.12633 | 2.00E-06 | 0.01349 | 2.00E-06 | 1.1417 | 2.00E-06 |
| Subacute Infarctions in Cortex regardless of size | CALM3 | Tau | Astrocyte | Ast.1 | 0.009976 | 0.1772914 | 0.008664 | 0.004 | 0.13673 | 0.004 | 0.05959 | 4.00E-03 | 0.1454 | 2.00E-06 |
| Subacute Infarctions in Cortex regardless of size | CALM3 | Tau | Astrocyte | Ast.2 | -0.021953 | 2.51E-08 | -0.097674 | 2.00E-06 | 3.11653 | 2.00E-06 | -0.03235 | 2.00E-06 | 3.0189 | 2.00E-06 |
| Subacute Infarctions in Cortex regardless of size | CALM3 | Tau | Astrocyte | Ast.3 | 0.006513 | 0.7248505 | 0.025594 | 2.00E-06 | 1.31918 | 2.00E-06 | 0.01903 | 2.00E-06 | 1.3448 | 2.00E-06 |
| Subacute Infarctions in Subcortex regardless of si | CALM3 | Amyloid | Astrocyte | Ast.2 | -0.021953 | 2.51E-08 | 0.03422 | 2.00E-06 | 2.02462 | 2.00E-06 | 0.01662 | 2.00E-06 | 2.0588 | 2.00E-06 |
| Subacute Infarctions in Subcortex regardless of si | CALM3 | Amyloid | Astrocyte | Ast.5 | 0.02911 | 0.0178496 | 0.015466 | 2.00E-06 | 1.1937 | 2.00E-06 | 0.01279 | 2.00E-06 | 1.2092 | 2.00E-06 |
| Subacute Infarctions in Subcortex regardless of si | CALM3 | Amyloid | Astrocyte | Ast.6 | -0.079942 | 9.65E-05 | 0.009308 | 0.028 | -0.97057 | 2.00E-06 | -0.00968 | 2.80E-02 | -0.9613 | 2.00E-06 |
| Subacute Infarctions in Subcortex regardless of si | CALM3 | Amyloid | Oligodendrocytes | Oli.2 | 0.024064 | 0.0687984 | 0.003243 | 0.004 | -0.09018 | 0.228 | -0.03731 | 0.256 | -0.0869 | 0.252 |
| Subacute Infarctions in Subcortex regardless of si | CALM3 | Amyloid | Oligodendrocytes | Oli.3 | -0.032296 | 0.1738721 | 0.019898 | 2.00E-06 | -0.12433 | 0.38 | -0.19053 | 0.5 | -0.1044 | 0.5 |
| Subacute Infarctions in Subcortex regardless of si | CALM3 | Amyloid | Oligodendrocytes | Oli.4 | -0.020698 | 0.0002835 | -0.010259 | 2.00E-06 | 2.41067 | 2.00E-06 | -0.00427 | 2.00E-06 | 2.4004 | 2.00E-06 |
| Subacute Infarctions in Subcortex regardless of si | CALM3 | Amyloid | Oligodendrocytes | Oli.8 | -0.058259 | 0.0139395 | -0.008055 | 0.036 | -0.83191 | 2.00E-06 | 0.00959 | 3.60E-02 | -0.84 | 2.00E-06 |
| Subacute Infarctions in Subcortex regardless of si | CALM3 | Amyloid | Oligodendrocytes | Oli.9 | -0.051595 | 0.0102126 | 0.014623 | 0.008 | 0.48882 | 2.00E-06 | 0.02905 | 8.00E-03 | 0.5034 | 2.00E-06 |
| Subacute Infarctions in Subcortex regardless of si | CALM3 | Amyloid | Oligodendrocytes | Oli.11 | 0.001636 | 0.8503092 | -0.002382 | 2.00E-06 | -0.80188 | 2.00E-06 | 0.00296 | 2.00E-06 | -0.8043 | 2.00E-06 |
| Subacute Infarctions in Subcortex regardless of si | CALM3 | Amyloid | Oligodendrocytes | Oli.12 | -0.013786 | 0.2452934 | 0.010342 | 2.00E-06 | 0.18607 | 0.028 | 0.05266 | 2.80E-02 | 0.1964 | 0.028 |
| Subacute Infarctions in Subcortex regardless of si | CALM3 | Tau | Astrocyte | Ast.2 | -0.021953 | 2.51E-08 | -0.025321 | 2.00E-06 | -1.0163 | 2.00E-06 | 0.02431 | 2.00E-06 | -1.0416 | 2.00E-06 |
| Subacute Infarctions in Subcortex regardless of si | CALM3 | Tau | Astrocyte | Ast.5 | 0.02911 | 0.0178496 | 0.030967 | 2.00E-06 | 1.33995 | 2.00E-06 | 0.02259 | 2.00E-06 | 1.3709 | 2.00E-06 |
| Subacute Infarctions in Subcortex regardless of si | CALM3 | Tau | Oligodendrocytes | Oli.3 | -0.032296 | 0.1738721 | 0.022515 | 0.008 | -0.56351 | 0.004 | -0.04162 | 1.20E-02 | -0.541 | 0.004 |
| Subacute Infarctions in Subcortex regardless of si | CALM3 | Tau | Oligodendrocytes | Oli.8 | -0.058259 | 0.0139395 | -0.007926 | 0.04 | -0.00881 | 0.968 | 0.47357 | 0.948 | -0.0167 | 0.948 |
| Subacute Infarctions in Subcortex regardless of si | CALM3 | Tau | Oligodendrocytes | Oli.11 | 0.001636 | 0.8503092 | -0.003323 | 2.00E-06 | 0.46435 | 2.00E-06 | -0.00721 | 2.00E-06 | 0.461 | 2.00E-06 |
| Subacute Infarctions regardless of size/location | CALM3 | Amyloid | Astrocyte | Ast.2 | -0.021953 | 2.51E-08 | 0.043673 | 2.00E-06 | 2.09755 | 2.00E-06 | 0.0204 | 2.00E-06 | 2.1412 | 2.00E-06 |
| Subacute Infarctions regardless of size/location | CALM3 | Amyloid | Astrocyte | Ast.3 | 0.006513 | 0.7248505 | 0.006023 | 0.048 | 0.20959 | 2.00E-06 | 0.02793 | 4.80E-02 | 0.2156 | 2.00E-06 |
| Subacute Infarctions regardless of size/location | CALM3 | Amyloid | Astrocyte | Ast.5 | 0.02911 | 0.0178496 | 0.007026 | 0.036 | 0.83565 | 2.00E-06 | 0.00834 | 3.60E-02 | 0.8427 | 2.00E-06 |
| Subacute Infarctions regardless of size/location | CALM3 | Amyloid | Oligodendrocytes | Oli.4 | -0.020698 | 0.0002835 | -0.008773 | 2.00E-06 | 2.44489 | 2.00E-06 | -0.0036 | 2.00E-06 | 2.4361 | 2.00E-06 |
| Subacute Infarctions regardless of size/location | CALM3 | Amyloid | Oligodendrocytes | Oli.8 | -0.058259 | 0.0139395 | -0.011921 | 0.004 | -0.57086 | 2.00E-06 | 0.02046 | 4.00E-03 | -0.5828 | 2.00E-06 |

| | | | | | | | | | | | | | | |
|---|---|---|---|---|---|---|---|---|---|---|---|---|---|---|
| Subacute Infarctions regardless of size/location | CALM3 | Amyloid | Oligodendrocytes | Oli.9 | -0.051595 | 0.0102126 | 0.009692 | 0.004 | 0.33488 | 2.00E-06 | 0.02813 | 4.00E-03 | 0.3446 | 2.00E-06 |
| Subacute Infarctions regardless of size/location | CALM3 | Amyloid | Oligodendrocytes | Oli.10 | 0.004192 | 0.4764373 | 0.001256 | 0.036 | 0.35188 | 2.00E-06 | 0.00356 | 3.60E-02 | 0.3531 | 2.00E-06 |
| Subacute Infarctions regardless of size/location | CALM3 | Amyloid | Oligodendrocytes | Oli.11 | 0.001636 | 0.8503092 | -0.002234 | 2.00E-06 | -0.44218 | 2.00E-06 | 0.00503 | 2.00E-06 | -0.4444 | 2.00E-06 |
| Subacute Infarctions regardless of size/location | CALM3 | Tau | Astrocyte | Ast.2 | -0.021953 | 2.51E-08 | -0.0331 | 2.00E-06 | -0.83406 | 2.00E-06 | 0.03817 | 2.00E-06 | -0.8672 | 2.00E-06 |
| Subacute Infarctions regardless of size/location | CALM3 | Tau | Astrocyte | Ast.3 | 0.006513 | 0.7248505 | 0.00991 | 0.048 | 0.46304 | 2.00E-06 | 0.02095 | 4.80E-02 | 0.4729 | 2.00E-06 |
| Subacute Infarctions regardless of size/location | CALM3 | Tau | Astrocyte | Ast.5 | 0.02911 | 0.0178496 | 0.013791 | 0.036 | 1.17051 | 2.00E-06 | 0.01164 | 3.60E-02 | 1.1843 | 2.00E-06 |
| Subacute Infarctions regardless of size/location | CALM3 | Tau | Astrocyte | Ast.9 | 0.274467 | 4.65E-24 | 0.078674 | 2.00E-06 | -4.12636 | 2.00E-06 | -0.01944 | 2.00E-06 | -4.0477 | 2.00E-06 |
| Subacute Infarctions regardless of size/location | CALM3 | Tau | Oligodendrocytes | Oli.8 | -0.058259 | 0.0139395 | -0.011718 | 0.008 | -0.17888 | 0.116 | 0.06148 | 8.40E-02 | -0.1906 | 0.076 |
| Subacute Infarctions regardless of size/location | CALM3 | Tau | Oligodendrocytes | Oli.11 | 0.001636 | 0.8503092 | -0.003 | 2.00E-06 | -0.06754 | 0.252 | 0.04252 | 0.228 | -0.0705 | 0.228 |
| Infarctions in Brainstem regardless of size/age | CALM3 | Amyloid | Astrocyte | Ast.2 | -0.021953 | 2.51E-08 | 0.146434 | 2.00E-06 | 5.07113 | 2.00E-06 | 0.02807 | 2.00E-06 | 5.2176 | 2.00E-06 |
| Infarctions in Brainstem regardless of size/age | CALM3 | Amyloid | Astrocyte | Ast.5 | 0.02911 | 0.0178496 | 0.028573 | 2.00E-06 | 3.20123 | 2.00E-06 | 0.00885 | 2.00E-06 | 3.2298 | 2.00E-06 |
| Infarctions in Brainstem regardless of size/age | CALM3 | Amyloid | Oligodendrocytes | Oli.2 | 0.024064 | 0.0687984 | -0.004934 | 2.00E-06 | -0.54637 | 2.00E-06 | 0.00895 | 2.00E-06 | -0.5513 | 2.00E-06 |
| Infarctions in Brainstem regardless of size/age | CALM3 | Amyloid | Oligodendrocytes | Oli.4 | -0.020698 | 0.0002835 | 0.063517 | 0.008 | 3.52885 | 2.00E-06 | 0.01768 | 8.00E-03 | 3.5924 | 2.00E-06 |
| Infarctions in Brainstem regardless of size/age | CALM3 | Amyloid | Oligodendrocytes | Oli.8 | -0.058259 | 0.0139395 | -0.023466 | 2.00E-06 | -0.41604 | 0.004 | 0.05339 | 2.00E-06 | -0.4395 | 2.00E-06 |
| Infarctions in Brainstem regardless of size/age | CALM3 | Amyloid | Oligodendrocytes | Oli.11 | 0.001636 | 0.8503092 | 0.002762 | 0.008 | -0.79346 | 2.00E-06 | -0.00349 | 8.00E-03 | -0.7907 | 2.00E-06 |
| Infarctions in Brainstem regardless of size/age | CALM3 | Amyloid | Oligodendrocytes | Oli.12 | -0.013786 | 0.2452934 | -0.017249 | 2.00E-06 | -0.47614 | 2.00E-06 | 0.03496 | 2.00E-06 | -0.4934 | 2.00E-06 |
| Infarctions in Brainstem regardless of size/age | CALM3 | Tau | Astrocyte | Ast.2 | -0.021953 | 2.51E-08 | -0.125002 | 2.00E-06 | 0.12412 | 0.208 | 141.945 | 0.92 | -0.0009 | 0.92 |
| Infarctions in Brainstem regardless of size/age | CALM3 | Tau | Astrocyte | Ast.5 | 0.02911 | 0.0178496 | 0.056284 | 2.00E-06 | 5.67933 | 2.00E-06 | 0.00981 | 2.00E-06 | 5.7356 | 2.00E-06 |
| Infarctions in Brainstem regardless of size/age | CALM3 | Tau | Oligodendrocytes | Oli.1 | -0.029595 | 0.0716711 | -0.015093 | 0.048 | 2.19097 | 2.00E-06 | -0.00694 | 4.80E-02 | 2.1759 | 2.00E-06 |
| Infarctions in Brainstem regardless of size/age | CALM3 | Tau | Oligodendrocytes | Oli.8 | -0.058259 | 0.0139395 | -0.023142 | 0.004 | 0.0872 | 0.728 | -0.36128 | 0.792 | 0.0641 | 0.796 |
| Infarctions in Brainstem regardless of size/age | CALM3 | Tau | Oligodendrocytes | Oli.11 | 0.001636 | 0.8503092 | 0.003399 | 0.008 | 0.64178 | 2.00E-06 | 0.00527 | 8.00E-03 | 0.6452 | 2.00E-06 |
| Infarctions in Cortex regardless of size/age | CALM3 | Amyloid | Astrocyte | Ast.1 | 0.009976 | 0.1772914 | 0.00805 | 2.00E-06 | 1.03501 | 2.00E-06 | 0.00772 | 2.00E-06 | 1.0431 | 2.00E-06 |
| Infarctions in Cortex regardless of size/age | CALM3 | Amyloid | Astrocyte | Ast.2 | -0.021953 | 2.51E-08 | 0.043962 | 2.00E-06 | 2.01471 | 2.00E-06 | 0.02135 | 2.00E-06 | 2.0587 | 2.00E-06 |
| Infarctions in Cortex regardless of size/age | CALM3 | Amyloid | Astrocyte | Ast.3 | 0.006513 | 0.7248505 | 0.008266 | 0.004 | 0.77242 | 2.00E-06 | 0.01059 | 4.00E-03 | 0.7807 | 2.00E-06 |
| Infarctions in Cortex regardless of size/age | CALM3 | Amyloid | Astrocyte | Ast.6 | -0.079942 | 9.65E-05 | 0.008619 | 0.008 | -0.98093 | 2.00E-06 | -0.00886 | 8.00E-03 | -0.9723 | 2.00E-06 |
| Infarctions in Cortex regardless of size/age | CALM3 | Amyloid | Oligodendrocytes | Oli.8 | -0.058259 | 0.0139395 | 0.00851 | 0.004 | 0.84328 | 2.00E-06 | 0.00999 | 4.00E-03 | 0.8518 | 2.00E-06 |
| Infarctions in Cortex regardless of size/age | CALM3 | Amyloid | Oligodendrocytes | Oli.13 | -0.00402 | 0.7758131 | 0.00457 | 0.016 | -1.27354 | 2.00E-06 | -0.0036 | 1.60E-02 | -1.269 | 2.00E-06 |
| Infarctions in Cortex regardless of size/age | CALM3 | Tau | Astrocyte | Ast.1 | 0.009976 | 0.1772914 | 0.011213 | 2.00E-06 | -0.22344 | 2.00E-06 | -0.05284 | 2.00E-06 | -0.2122 | 2.00E-06 |
| Infarctions in Cortex regardless of size/age | CALM3 | Tau | Astrocyte | Ast.2 | -0.021953 | 2.51E-08 | -0.037064 | 2.00E-06 | 1.27723 | 2.00E-06 | -0.02989 | 2.00E-06 | 1.2402 | 2.00E-06 |
| Infarctions in Cortex regardless of size/age | CALM3 | Tau | Astrocyte | Ast.3 | 0.006513 | 0.7248505 | 0.013967 | 0.004 | 0.13406 | 0.056 | 0.09435 | 4.80E-02 | 0.148 | 0.044 |
| Infarctions in Cortex regardless of size/age | CALM3 | Tau | Astrocyte | Ast.8 | 0.068868 | 0.1961649 | 0.277416 | 2.00E-06 | -6.76573 | 2.00E-06 | -0.04276 | 2.00E-06 | -6.4883 | 2.00E-06 |
| Infarctions in Cortex regardless of size/age | CALM3 | Tau | Astrocyte | Ast.9 | 0.274467 | 4.65E-24 | 0.067585 | 2.00E-06 | -1.33669 | 2.00E-06 | -0.05325 | 2.00E-06 | -1.2691 | 2.00E-06 |
| Infarctions in Cortex regardless of size/age | CALM3 | Tau | Oligodendrocytes | Oli.1 | -0.029595 | 0.0716711 | 0.013205 | 0.012 | -0.5898 | 2.00E-06 | -0.0229 | 1.20E-02 | -0.5766 | 2.00E-06 |
| Infarctions in Cortex regardless of size/age | CALM3 | Tau | Oligodendrocytes | Oli.8 | -0.058259 | 0.0139395 | 0.009181 | 0.008 | -0.76574 | 2.00E-06 | -0.01214 | 8.00E-03 | -0.7566 | 2.00E-06 |

| | | | | | | | | | | | | | | |
|---|---|---|---|---|---|---|---|---|---|---|---|---|---|---|
| Infarctions in Subcortex regardless of size/age | CALM3 | Amyloid | Astrocyte | Ast.2 | -0.021953 | 2.51E-08 | -0.039305 | 2.00E-06 | 1.03858 | 2.00E-06 | -0.03933 | 2.00E-06 | 0.9993 | 2.00E-06 |
| Infarctions in Subcortex regardless of size/age | CALM3 | Amyloid | Astrocyte | Ast.5 | 0.02911 | 0.0178496 | 0.006241 | 0.016 | 1.1754 | 2.00E-06 | 0.00528 | 1.60E-02 | 1.1816 | 2.00E-06 |
| Infarctions in Subcortex regardless of size/age | CALM3 | Amyloid | Astrocyte | Ast.6 | -0.079942 | 9.65E-05 | 0.011563 | 0.004 | -1.06323 | 2.00E-06 | -0.011 | 4.00E-03 | -1.0517 | 2.00E-06 |
| Infarctions in Subcortex regardless of size/age | CALM3 | Amyloid | Astrocyte | Ast.7 | -0.201201 | 1.70E-06 | 0.038038 | 0.008 | -1.82173 | 2.00E-06 | -0.02133 | 8.00E-03 | -1.7837 | 2.00E-06 |
| Infarctions in Subcortex regardless of size/age | CALM3 | Amyloid | Oligodendrocytes | Oli.2 | 0.024064 | 0.0687984 | -0.001696 | 0.04 | -0.16754 | 2.00E-06 | 0.01002 | 0.04 | -0.1692 | 2.00E-06 |
| Infarctions in Subcortex regardless of size/age | CALM3 | Amyloid | Oligodendrocytes | Oli.4 | -0.020698 | 0.0002835 | -0.007075 | 2.00E-06 | 2.2433 | 2.00E-06 | -0.00316 | 2.00E-06 | 2.2362 | 2.00E-06 |
| Infarctions in Subcortex regardless of size/age | CALM3 | Amyloid | Oligodendrocytes | Oli.8 | -0.058259 | 0.0139395 | 0.006412 | 0.016 | -0.10072 | 0.192 | -0.06798 | 0.248 | -0.0943 | 0.232 |
| Infarctions in Subcortex regardless of size/age | CALM3 | Amyloid | Oligodendrocytes | Oli.9 | -0.051595 | 0.0102126 | 0.007134 | 0.024 | -0.28585 | 2.00E-06 | -0.0256 | 2.40E-02 | -0.2787 | 2.00E-06 |
| Infarctions in Subcortex regardless of size/age | CALM3 | Tau | Astrocyte | Ast.2 | -0.021953 | 2.51E-08 | 0.026648 | 2.00E-06 | 0.33194 | 2.00E-06 | 0.07431 | 2.00E-06 | 0.3586 | 2.00E-06 |
| Infarctions in Subcortex regardless of size/age | CALM3 | Tau | Astrocyte | Ast.5 | 0.02911 | 0.0178496 | 0.01222 | 0.016 | 2.12297 | 2.00E-06 | 0.00572 | 1.60E-02 | 2.1352 | 2.00E-06 |
| Infarctions in Subcortex regardless of size/age | CALM3 | Tau | Astrocyte | Ast.10 | 0.110275 | 2.66E-06 | -0.049935 | 2.00E-06 | 4.36571 | 2.00E-06 | -0.01157 | 2.00E-06 | 4.3158 | 2.00E-06 |
| Infarctions in Subcortex regardless of size/age | CALM3 | Tau | Oligodendrocytes | Oli.8 | -0.058259 | 0.0139395 | 0.006273 | 0.02 | -0.42309 | 2.00E-06 | -0.01505 | 0.02 | -0.4168 | 2.00E-06 |
| Gross Acute Infarctions in Cortex | COL4A2 | Pathological AD | Endothelial | End.4 | -0.031269 | 0.5256832 | -0.01206 | 0.028 | -0.20948 | 2.00E-06 | 0.05456 | 2.80E-02 | -0.221 | 2.00E-06 |
| Gross Acute Infarctions any location | COL4A2 | Pathological AD | Endothelial | End.3 | 0.031263 | 0.6208498 | 0.024548 | 0.02 | -0.12788 | 0.012 | -0.23206 | 0.08 | -0.1058 | 0.06 |
| Gross Acute Infarctions any location | COL4A2 | Pathological AD | Endothelial | End.4 | -0.031269 | 0.5256832 | -0.014156 | 0.036 | -0.18489 | 2.00E-06 | 0.07138 | 3.60E-02 | -0.1983 | 2.00E-06 |
| Gross Chronic Infarctions in Brainstem | COL4A2 | Pathological AD | Endothelial | End.4 | -0.031269 | 0.5256832 | 0.006829 | 0.004 | 0.05941 | 0.296 | 0.1022 | 0.236 | 0.0668 | 0.232 |
| Gross chronic infarctions in cortex | COL4A2 | Pathological AD | Endothelial | End.4 | -0.031269 | 0.5256832 | 0.003963 | 0.02 | 0.10944 | 2.00E-06 | 0.03473 | 0.02 | 0.1141 | 2.00E-06 |
| Gross chronic infarctions in subcortex | COL4A2 | Pathological AD | Endothelial | End.4 | -0.031269 | 0.5256832 | 0.002925 | 0.028 | 0.10446 | 2.00E-06 | 0.02713 | 2.80E-02 | 0.1078 | 2.00E-06 |
| Gross chronic infarctions in subcortex | COL4A2 | Pathological AD | SMC | SMC.1 | -0.435166 | 0.074624 | -0.008829 | 0.036 | 0.21526 | 2.00E-06 | -0.04331 | 3.60E-02 | 0.2039 | 2.00E-06 |
| Gross chronic infarctions regardless of location | COL4A2 | Pathological AD | Endothelial | End.3 | 0.031263 | 0.6208498 | -0.0042 | 0.04 | 0.11135 | 2.00E-06 | -0.03945 | 0.04 | 0.1065 | 2.00E-06 |
| Gross chronic infarctions regardless of location | COL4A2 | Pathological AD | Endothelial | End.4 | -0.031269 | 0.5256832 | 0.004049 | 0.024 | 0.09851 | 2.00E-06 | 0.0393 | 2.40E-02 | 0.103 | 2.00E-06 |
| Gross chronic infarctions regardless of location | COL4A2 | Pathological AD | SMC | SMC.1 | -0.435166 | 0.074624 | -0.010567 | 0.016 | 0.0339 | 0.424 | -0.45804 | 0.624 | 0.0231 | 0.608 |
| Gross Infarctions in Cortex regardless of age | COL4A2 | Pathological AD | SMC | SMC.1 | -0.435166 | 0.074624 | -0.009 | 0.044 | -0.2278 | 2.00E-06 | 0.03803 | 4.40E-02 | -0.2367 | 2.00E-06 |
| Gross infarctions in subcortex regardless of age | COL4A2 | Pathological AD | SMC | SMC.1 | -0.435166 | 0.074624 | -0.010732 | 0.012 | 0.04631 | 0.304 | -0.30491 | 0.476 | 0.0352 | 0.464 |
| Micro Chronic Infarctions in Subcortex | COL4A2 | Pathological AD | Astrocyte | Ast.10 | -0.020631 | 0.32991 | -0.000702 | 0.036 | 0.02422 | 0.028 | -0.03 | 0.08 | 0.0234 | 0.044 |
| Micro subacute infarctions regardless of location | COL4A2 | Pathological AD | Erythrocytes | Erythrocyte | 0.012609 | 0.9004106 | 0.020658 | 0.02 | -0.16017 | 0.128 | -0.14548 | 0.196 | -0.142 | 0.176 |
| Acute Infarctions in Cortex regardless of size | COL4A2 | Pathological AD | Endothelial | End.4 | -0.031269 | 0.5256832 | -0.011433 | 0.004 | -0.07347 | 0.168 | 0.13559 | 0.104 | -0.0843 | 0.108 |
| Acute Infarctions in Subcortex regardless of size | COL4A2 | Pathological AD | Endothelial | End.4 | -0.031269 | 0.5256832 | -0.012626 | 0.036 | -0.07214 | 0.388 | 0.15004 | 0.276 | -0.0842 | 0.264 |
| Acute Infarctions regardless of size/location | COL4A2 | Pathological AD | Endothelial | End.4 | -0.031269 | 0.5256832 | -0.012128 | 0.004 | -0.05645 | 0.244 | 0.1782 | 0.132 | -0.0681 | 0.136 |
| Chronic Infarctions in Brainstem regardless of size | COL4A2 | Pathological AD | Endothelial | End.4 | -0.031269 | 0.5256832 | 0.005967 | 0.004 | 0.086 | 0.104 | 0.06431 | 8.40E-02 | 0.0928 | 0.08 |
| Chronic Infarctions in Cortex regardless of size | COL4A2 | Pathological AD | Endothelial | End.4 | -0.031269 | 0.5256832 | 0.003094 | 0.04 | 0.08698 | 2.00E-06 | 0.03422 | 0.04 | 0.0904 | 2.00E-06 |
| Chronic Infarctions in Subcortex regardless of size | COL4A2 | Pathological AD | Endothelial | End.3 | 0.031263 | 0.6208498 | -0.004802 | 0.032 | 0.12461 | 2.00E-06 | -0.0404 | 3.20E-02 | 0.1189 | 2.00E-06 |
| Chronic infarctions regardless of size/location | COL4A2 | Pathological AD | Endothelial | End.3 | 0.031263 | 0.6208498 | -0.006049 | 0.02 | 0.14784 | 2.00E-06 | -0.04304 | 0.02 | 0.1405 | 2.00E-06 |
| Chronic infarctions regardless of size/location | COL4A2 | Pathological AD | Endothelial | End.4 | -0.031269 | 0.5256832 | 0.003889 | 0.024 | 0.10354 | 2.00E-06 | 0.03605 | 2.40E-02 | 0.1079 | 2.00E-06 |

| | | | | | | | | | | | | | | |
|---|---|---|---|---|---|---|---|---|---|---|---|---|---|---|
| Subacute Infarctions in Brainstem regardless of si | COL4A2 | Pathological AD | Endothelial | End.4 | -0.031269 | 0.5256832 | -0.009446 | 0.028 | 0.14263 | 0.028 | -0.07236 | 5.60E-02 | 0.1305 | 0.028 |
| Subacute Infarctions in Subcortex regardless of si | COL4A2 | Pathological AD | Astrocyte | Ast.10 | -0.020631 | 0.32991 | 0.002527 | 0.024 | -0.33296 | 2.00E-06 | -0.00761 | 2.40E-02 | -0.332 | 2.00E-06 |
| Subacute Infarctions in Subcortex regardless of si | COL4A2 | Pathological AD | SMC | SMC.1 | -0.435166 | 0.074624 | -0.009259 | 0.04 | -0.28806 | 2.00E-06 | 0.03111 | 0.04 | -0.2976 | 2.00E-06 |
| Gross Acute Infarctions in Cortex | COL4A2 | Amyloid | Astrocyte | Ast.1 | -0.000935 | 0.9014161 | -0.004017 | 2.00E-06 | -0.21575 | 2.00E-06 | 0.01828 | 2.00E-06 | -0.2198 | 2.00E-06 |
| Gross Acute Infarctions in Cortex | COL4A2 | Tau | Astrocyte | Ast.2 | -0.042002 | 0.0050485 | 0.034675 | 0.016 | -0.96107 | 0.096 | -0.03743 | 0.112 | -0.9264 | 0.096 |
| Gross Acute Infarctions in Cortex | COL4A2 | Tau | Endothelial | End.4 | -0.031269 | 0.5256832 | -0.214824 | 0.008 | -0.18361 | 0.8 | 0.53918 | 0.492 | -0.3984 | 0.492 |
| Gross Acute Infarctions any location | COL4A2 | Amyloid | Astrocyte | Ast.1 | -0.000935 | 0.9014161 | -0.003186 | 0.008 | -0.15405 | 0.028 | 0.02026 | 3.20E-02 | -0.1572 | 0.024 |
| Gross Acute Infarctions any location | COL4A2 | Tau | Astrocyte | Ast.2 | -0.042002 | 0.0050485 | 0.034675 | 0.016 | -0.96107 | 0.096 | -0.03743 | 0.112 | -0.9264 | 0.096 |
| Gross Acute Infarctions any location | COL4A2 | Tau | Astrocyte | Ast.5 | 0.062998 | 0.0255149 | 0.006489 | 0.016 | 2.13612 | 2.00E-06 | 0.00303 | 1.60E-02 | 2.1426 | 2.00E-06 |
| Gross Acute Infarctions any location | COL4A2 | Tau | Endothelial | End.4 | -0.031269 | 0.5256832 | -0.252444 | 0.008 | -0.35192 | 0.564 | 0.4177 | 0.324 | -0.6044 | 0.324 |
| Gross Chronic Infarctions in Brainstem | COL4A2 | Tau | Astrocyte | Ast.5 | 0.062998 | 0.0255149 | 0.01753 | 0.02 | 1.75554 | 2.00E-06 | 0.00989 | 0.02 | 1.7731 | 2.00E-06 |
| Gross Chronic Infarctions in Brainstem | COL4A2 | Tau | Endothelial | End.4 | -0.031269 | 0.5256832 | 0.115248 | 0.02 | -1.28543 | 0.076 | -0.09849 | 0.116 | -1.1702 | 0.096 |
| Gross chronic infarctions in cortex | COL4A2 | Amyloid | Astrocyte | Ast.1 | -0.000935 | 0.9014161 | -0.003678 | 2.00E-06 | -0.41733 | 2.00E-06 | 0.00874 | 2.00E-06 | -0.421 | 2.00E-06 |
| Gross chronic infarctions in cortex | COL4A2 | Amyloid | Astrocyte | Ast.5 | 0.062998 | 0.0255149 | -0.003812 | 0.024 | 1.84799 | 2.00E-06 | -0.00207 | 2.40E-02 | 1.8442 | 2.00E-06 |
| Gross chronic infarctions in cortex | COL4A2 | Amyloid | Fibroblast | Fib.2 | -0.245029 | 0.0936047 | 0.069758 | 0.036 | 1.47826 | 2.00E-06 | 0.04506 | 3.60E-02 | 1.548 | 2.00E-06 |
| Gross chronic infarctions in cortex | COL4A2 | Amyloid | SMC | SMC.1 | -0.435166 | 0.074624 | -0.1852 | 0.044 | -2.39958 | 2.00E-06 | 0.07165 | 4.40E-02 | -2.5848 | 2.00E-06 |
| Gross chronic infarctions in cortex | COL4A2 | Tau | Astrocyte | Ast.5 | 0.062998 | 0.0255149 | -0.011033 | 2.00E-06 | 2.89361 | 2.00E-06 | -0.00383 | 2.00E-06 | 2.8826 | 2.00E-06 |
| Gross chronic infarctions in cortex | COL4A2 | Tau | Astrocyte | Ast.6 | 0.1368 | 1.37E-07 | 0.01481 | 0.016 | 0.98555 | 2.00E-06 | 0.0148 | 1.60E-02 | 1.0004 | 2.00E-06 |
| Gross chronic infarctions in cortex | COL4A2 | Tau | Endothelial | End.4 | -0.031269 | 0.5256832 | 0.072889 | 0.024 | 0.60674 | 0.156 | 0.10725 | 0.144 | 0.6796 | 0.12 |
| Gross chronic infarctions in cortex | COL4A2 | Tau | SMC | SMC.1 | -0.435166 | 0.074624 | 0.10242 | 0.048 | 0.19978 | 0.744 | 0.33891 | 0.608 | 0.3022 | 0.6 |
| Gross chronic infarctions in subcortex | COL4A2 | Amyloid | Astrocyte | Ast.1 | -0.000935 | 0.9014161 | -0.001566 | 0.004 | 0.22575 | 2.00E-06 | -0.00699 | 4.00E-03 | 0.2242 | 2.00E-06 |
| Gross chronic infarctions in subcortex | COL4A2 | Amyloid | Fibroblast | Fib.2 | -0.245029 | 0.0936047 | 0.068945 | 0.012 | 1.25873 | 2.00E-06 | 0.05193 | 1.20E-02 | 1.3277 | 2.00E-06 |
| Gross chronic infarctions in subcortex | COL4A2 | Amyloid | SMC | SMC.1 | -0.435166 | 0.074624 | -0.178302 | 0.036 | -1.8534 | 2.00E-06 | 0.08776 | 3.60E-02 | -2.0317 | 2.00E-06 |
| Gross chronic infarctions in subcortex | COL4A2 | Tau | Astrocyte | Ast.6 | 0.1368 | 1.37E-07 | -0.018171 | 0.016 | -0.40855 | 0.012 | 0.04258 | 0.02 | -0.4267 | 0.004 |
| Gross chronic infarctions in subcortex | COL4A2 | Tau | Endothelial | End.1 | -0.077737 | 0.0248621 | 0.061389 | 2.00E-06 | 1.57557 | 2.00E-06 | 0.0375 | 2.00E-06 | 1.637 | 2.00E-06 |
| Gross chronic infarctions in subcortex | COL4A2 | Tau | Endothelial | End.4 | -0.031269 | 0.5256832 | 0.05401 | 0.024 | 1.01286 | 0.004 | 0.05062 | 2.80E-02 | 1.0669 | 0.004 |
| Gross chronic infarctions in subcortex | COL4A2 | Tau | SMC | SMC.1 | -0.435166 | 0.074624 | 0.099493 | 0.04 | 0.18751 | 0.66 | 0.34666 | 0.468 | 0.287 | 0.452 |
| Gross chronic infarctions regardless of location | COL4A2 | Amyloid | Astrocyte | Ast.1 | -0.000935 | 0.9014161 | -0.002379 | 2.00E-06 | -0.11884 | 2.00E-06 | 0.01962 | 2.00E-06 | -0.1212 | 2.00E-06 |
| Gross chronic infarctions regardless of location | COL4A2 | Amyloid | Fibroblast | Fib.2 | -0.245029 | 0.0936047 | 0.081508 | 0.032 | 1.64272 | 2.00E-06 | 0.04727 | 3.20E-02 | 1.7242 | 2.00E-06 |
| Gross chronic infarctions regardless of location | COL4A2 | Amyloid | SMC | SMC.1 | -0.435166 | 0.074624 | -0.185187 | 0.016 | -2.65738 | 2.00E-06 | 0.06515 | 1.60E-02 | -2.8426 | 2.00E-06 |
| Gross chronic infarctions regardless of location | COL4A2 | Tau | Astrocyte | Ast.2 | -0.042002 | 0.0050485 | 0.003748 | 0.024 | 3.45446 | 2.00E-06 | 0.00108 | 2.40E-02 | 3.4582 | 2.00E-06 |
| Gross chronic infarctions regardless of location | COL4A2 | Tau | Endothelial | End.1 | -0.077737 | 0.0248621 | 0.057504 | 2.00E-06 | 2.09306 | 2.00E-06 | 0.02674 | 2.00E-06 | 2.1506 | 2.00E-06 |
| Gross chronic infarctions regardless of location | COL4A2 | Tau | Endothelial | End.4 | -0.031269 | 0.5256832 | 0.070142 | 0.02 | 1.24028 | 2.00E-06 | 0.05353 | 0.02 | 1.3104 | 2.00E-06 |
| Gross chronic infarctions regardless of location | COL4A2 | Tau | Fibroblast | Fib.2 | -0.245029 | 0.0936047 | -0.131752 | 0.036 | 3.5473 | 2.00E-06 | -0.03857 | 3.60E-02 | 3.4156 | 2.00E-06 |

| | | | | | | | | | | | | | | |
|---|---|---|---|---|---|---|---|---|---|---|---|---|---|---|
| Gross chronic infarctions regardless of location | COL4A2 | Tau | SMC | SMC.1 | -0.435166 | 0.074624 | 0.104907 | 0.02 | 0.65932 | 0.072 | 0.13727 | 4.80E-02 | 0.7642 | 0.028 |
| Gross subacute infarctions in cortex | COL4A2 | Tau | Astrocyte | Ast.6 | 0.1368 | 1.37E-07 | -0.017746 | 0.048 | -1.62458 | 2.00E-06 | 0.01081 | 4.80E-02 | -1.6423 | 2.00E-06 |
| Gross Subacute Infarctions any location | COL4A2 | Tau | Astrocyte | Ast.5 | 0.062998 | 0.0255149 | 0.012457 | 0.004 | 1.86999 | 2.00E-06 | 0.00662 | 4.00E-03 | 1.8824 | 2.00E-06 |
| Gross Infarctions in Cortex regardless of age | COL4A2 | Amyloid | Astrocyte | Ast.1 | -0.000935 | 0.9014161 | -0.003182 | 2.00E-06 | 0.43809 | 2.00E-06 | -0.00732 | 2.00E-06 | 0.4349 | 2.00E-06 |
| Gross Infarctions in Cortex regardless of age | COL4A2 | Amyloid | Astrocyte | Ast.5 | 0.062998 | 0.0255149 | -0.002612 | 0.024 | 1.77885 | 2.00E-06 | -0.00147 | 2.40E-02 | 1.7762 | 2.00E-06 |
| Gross Infarctions in Cortex regardless of age | COL4A2 | Amyloid | Fibroblast | Fib.2 | -0.245029 | 0.0936047 | 0.081751 | 0.008 | 0.7019 | 0.076 | 0.10432 | 0.06 | 0.7836 | 0.052 |
| Gross Infarctions in Cortex regardless of age | COL4A2 | Amyloid | SMC | SMC.1 | -0.435166 | 0.074624 | -0.188312 | 0.036 | -2.30292 | 2.00E-06 | 0.07559 | 3.60E-02 | -2.4912 | 2.00E-06 |
| Gross Infarctions in Cortex regardless of age | COL4A2 | Tau | Astrocyte | Ast.5 | 0.062998 | 0.0255149 | -0.007257 | 2.00E-06 | 2.07427 | 2.00E-06 | -0.00351 | 2.00E-06 | 2.067 | 2.00E-06 |
| Gross Infarctions in Cortex regardless of age | COL4A2 | Tau | SMC | SMC.1 | -0.435166 | 0.074624 | 0.10456 | 0.04 | 0.19375 | 0.732 | 0.35051 | 0.56 | 0.2983 | 0.552 |
| Gross infarctions in subcortex regardless of age | COL4A2 | Amyloid | Astrocyte | Ast.1 | -0.000935 | 0.9014161 | -0.001209 | 0.028 | 0.3642 | 2.00E-06 | -0.00333 | 2.80E-02 | 0.363 | 2.00E-06 |
| Gross infarctions in subcortex regardless of age | COL4A2 | Amyloid | SMC | SMC.1 | -0.435166 | 0.074624 | -0.191334 | 0.012 | -2.25081 | 2.00E-06 | 0.07835 | 1.20E-02 | -2.4421 | 2.00E-06 |
| Gross infarctions in subcortex regardless of age | COL4A2 | Tau | Astrocyte | Ast.5 | 0.062998 | 0.0255149 | 0.004189 | 0.008 | 2.61043 | 2.00E-06 | 0.0016 | 8.00E-03 | 2.6146 | 2.00E-06 |
| Gross infarctions in subcortex regardless of age | COL4A2 | Tau | Astrocyte | Ast.6 | 0.1368 | 1.37E-07 | -0.011895 | 0.024 | -0.93704 | 2.00E-06 | 0.01254 | 2.40E-02 | -0.9489 | 2.00E-06 |
| Gross infarctions in subcortex regardless of age | COL4A2 | Tau | Endothelial | End.1 | -0.077737 | 0.0248621 | 0.054023 | 0.008 | 1.54556 | 2.00E-06 | 0.03377 | 8.00E-03 | 1.5996 | 2.00E-06 |
| Gross infarctions in subcortex regardless of age | COL4A2 | Tau | SMC | SMC.1 | -0.435166 | 0.074624 | 0.109075 | 0.016 | 0.36095 | 0.412 | 0.23206 | 0.272 | 0.47 | 0.264 |
| Micro Acute Infarctions regardless of location | COL4A2 | Tau | Endothelial | End.1 | -0.077737 | 0.0248621 | 0.105884 | 0.016 | -0.60147 | 0.284 | -0.21365 | 0.384 | -0.4956 | 0.368 |
| Micro Chronic Infarctions in Cortex | COL4A2 | Tau | Astrocyte | Ast.6 | 0.1368 | 1.37E-07 | -0.015905 | 0.02 | 2.52921 | 2.00E-06 | -0.00633 | 0.02 | 2.5133 | 2.00E-06 |
| Micro Chronic Infarctions in Subcortex | COL4A2 | Tau | Astrocyte | Ast.2 | -0.042002 | 0.0050485 | 0.006785 | 0.04 | -0.67099 | 2.00E-06 | -0.01022 | 0.04 | -0.6642 | 2.00E-06 |
| Micro Chronic Infarctions in Subcortex | COL4A2 | Tau | Astrocyte | Ast.5 | 0.062998 | 0.0255149 | -0.006304 | 0.004 | 1.51618 | 2.00E-06 | -0.00418 | 4.00E-03 | 1.5099 | 2.00E-06 |
| Chronic microinfarcts (regardless of location) | COL4A2 | Amyloid | Fibroblast | Fib.2 | -0.245029 | 0.0936047 | 0.075851 | 0.028 | -0.38958 | 0.288 | -0.24178 | 0.416 | -0.3137 | 0.388 |
| Chronic microinfarcts (regardless of location) | COL4A2 | Tau | Astrocyte | Ast.5 | 0.062998 | 0.0255149 | -0.003888 | 0.012 | 0.85337 | 2.00E-06 | -0.00458 | 1.20E-02 | 0.8495 | 2.00E-06 |
| Chronic microinfarcts (regardless of location) | COL4A2 | Tau | Astrocyte | Ast.8 | -0.075723 | 0.2616564 | 0.041037 | 0.04 | -7.08014 | 2.00E-06 | -0.00583 | 0.04 | -7.0391 | 2.00E-06 |
| Micro subacute infarctions in cortex | COL4A2 | Tau | Astrocyte | Ast.5 | 0.062998 | 0.0255149 | 0.016917 | 2.00E-06 | -1.68191 | 2.00E-06 | -0.01016 | 2.00E-06 | -1.665 | 2.00E-06 |
| Micro Subacute Infarctions in Subcortex | COL4A2 | Tau | Astrocyte | Ast.5 | 0.062998 | 0.0255149 | 0.013672 | 0.004 | 1.36535 | 2.00E-06 | 0.00991 | 4.00E-03 | 1.379 | 2.00E-06 |
| Micro Subacute Infarctions in Subcortex | COL4A2 | Tau | Astrocyte | Ast.6 | 0.1368 | 1.37E-07 | -0.014193 | 0.048 | -1.62036 | 2.00E-06 | 0.00868 | 4.80E-02 | -1.6346 | 2.00E-06 |
| Micro subacute infarctions regardless of location | COL4A2 | Amyloid | Astrocyte | Ast.1 | -0.000935 | 0.9014161 | -0.001818 | 0.036 | -1.5322 | 2.00E-06 | 0.00119 | 3.60E-02 | -1.534 | 2.00E-06 |
| Micro subacute infarctions regardless of location | COL4A2 | Amyloid | Fibroblast | Fib.2 | -0.245029 | 0.0936047 | -0.113585 | 0.024 | -1.79325 | 2.00E-06 | 0.05957 | 2.40E-02 | -1.9068 | 2.00E-06 |
| Micro subacute infarctions regardless of location | COL4A2 | Tau | Astrocyte | Ast.5 | 0.062998 | 0.0255149 | 0.012736 | 0.004 | 1.35655 | 2.00E-06 | 0.0093 | 4.00E-03 | 1.3693 | 2.00E-06 |
| Micro subacute infarctions regardless of location | COL4A2 | Tau | Astrocyte | Ast.6 | 0.1368 | 1.37E-07 | -0.018666 | 0.02 | -1.05285 | 2.00E-06 | 0.01742 | 0.02 | -1.0715 | 2.00E-06 |
| Micro Infarctions in Brainstem regardless of age | COL4A2 | Amyloid | Astrocyte | Ast.1 | -0.000935 | 0.9014161 | -0.003493 | 2.00E-06 | -1.76949 | 2.00E-06 | 0.00197 | 2.00E-06 | -1.773 | 2.00E-06 |
| Micro Infarctions in Brainstem regardless of age | COL4A2 | Tau | Astrocyte | Ast.2 | -0.042002 | 0.0050485 | 0.040121 | 0.008 | 0.37113 | 0.476 | 0.09756 | 0.46 | 0.4113 | 0.452 |
| Micro subacute infarctions regardless of age | COL4A2 | Tau | Astrocyte | Ast.8 | -0.075723 | 0.2616564 | 0.037995 | 0.04 | -7.14777 | 2.00E-06 | -0.00534 | 0.04 | -7.1098 | 2.00E-06 |
| Micro Infarctions in Subcortex regardless of age | COL4A2 | Tau | Astrocyte | Ast.5 | 0.062998 | 0.0255149 | 0.004099 | 0.008 | 2.03517 | 2.00E-06 | 0.00201 | 8.00E-03 | 2.0393 | 2.00E-06 |
| Acute Infarctions in Cortex regardless of size | COL4A2 | Amyloid | Astrocyte | Ast.1 | -0.000935 | 0.9014161 | -0.003321 | 0.004 | -0.30172 | 2.00E-06 | 0.01089 | 4.00E-03 | -0.305 | 2.00E-06 |

| | | | | | | | | | | | | | | |
|---|---|---|---|---|---|---|---|---|---|---|---|---|---|---|
| Acute Infarctions in Cortex regardless of size | COL4A2 | Tau | Astrocyte | Ast.2 | -0.042002 | 0.0050485 | 0.03848 | 0.008 | -0.98333 | 0.044 | -0.04073 | 6.40E-02 | -0.9448 | 0.056 |
| Acute Infarctions in Cortex regardless of size | COL4A2 | Tau | Astrocyte | Ast.5 | 0.062998 | 0.0255149 | 0.004904 | 0.04 | 1.74023 | 2.00E-06 | 0.00281 | 0.04 | 1.7451 | 2.00E-06 |
| Acute Infarctions in Cortex regardless of size | COL4A2 | Tau | Endothelial | End.4 | -0.031269 | 0.5256832 | -0.175629 | 0.008 | -0.66568 | 0.196 | 0.20876 | 0.1 | -0.8413 | 0.092 |
| Acute Infarctions in Subcortex regardless of size | COL4A2 | Tau | Endothelial | End.4 | -0.031269 | 0.5256832 | -0.199179 | 0.032 | 0.96036 | 0.38 | -0.26167 | 0.472 | 0.7612 | 0.464 |
| Acute Infarctions regardless of size/location | COL4A2 | Tau | Astrocyte | Ast.2 | -0.042002 | 0.0050485 | 0.034558 | 2.00E-06 | -3.7584 | 2.00E-06 | -0.00928 | 2.00E-06 | -3.7238 | 2.00E-06 |
| Acute Infarctions regardless of size/location | COL4A2 | Tau | Astrocyte | Ast.5 | 0.062998 | 0.0255149 | 0.006956 | 0.004 | 1.15096 | 2.00E-06 | 0.00601 | 4.00E-03 | 1.1579 | 2.00E-06 |
| Acute Infarctions regardless of size/location | COL4A2 | Tau | Endothelial | End.4 | -0.031269 | 0.5256832 | -0.182693 | 0.012 | -0.89617 | 0.06 | 0.16934 | 0.04 | -1.0789 | 0.028 |
| Chronic Infarctions in Brainstem regardless of size | COL4A2 | Tau | Astrocyte | Ast.5 | 0.062998 | 0.0255149 | 0.013109 | 0.048 | 1.56039 | 2.00E-06 | 0.00833 | 4.80E-02 | 1.5735 | 2.00E-06 |
| Chronic Infarctions in Brainstem regardless of size | COL4A2 | Tau | Endothelial | End.4 | -0.031269 | 0.5256832 | 0.109058 | 0.016 | -1.8414 | 0.012 | -0.06295 | 3.20E-02 | -1.7323 | 0.016 |
| Chronic Infarctions in Cortex regardless of size | COL4A2 | Amyloid | Astrocyte | Ast.1 | -0.000935 | 0.9014161 | -0.001665 | 0.008 | 0.66341 | 2.00E-06 | -0.00252 | 8.00E-03 | 0.6617 | 2.00E-06 |
| Chronic Infarctions in Cortex regardless of size | COL4A2 | Tau | Endothelial | End.4 | -0.031269 | 0.5256832 | 0.056697 | 0.016 | -0.54915 | 0.14 | -0.11513 | 0.18 | -0.4925 | 0.164 |
| Chronic Infarctions in Subcortex regardless of size | COL4A2 | Amyloid | Endothelial | End.3 | 0.031263 | 0.6208498 | -0.041624 | 0.044 | 1.94371 | 2.00E-06 | -0.02188 | 4.40E-02 | 1.9021 | 2.00E-06 |
| Chronic Infarctions in Subcortex regardless of size | COL4A2 | Amyloid | Fibroblast | Fib.2 | -0.245029 | 0.0936047 | 0.075876 | 0.016 | 0.04319 | 0.824 | 0.63724 | 0.676 | 0.1191 | 0.668 |
| Chronic Infarctions in Subcortex regardless of size | COL4A2 | Tau | Astrocyte | Ast.2 | -0.042002 | 0.0050485 | 0.005055 | 0.024 | 0.20582 | 2.00E-06 | 0.02397 | 2.40E-02 | 0.2109 | 2.00E-06 |
| Chronic Infarctions in Subcortex regardless of size | COL4A2 | Tau | Astrocyte | Ast.5 | 0.062998 | 0.0255149 | -0.004408 | 0.016 | 1.62815 | 2.00E-06 | -0.00271 | 1.60E-02 | 1.6237 | 2.00E-06 |
| Chronic Infarctions in Subcortex regardless of size | COL4A2 | Tau | Astrocyte | Ast.6 | 0.1368 | 1.37E-07 | -0.011994 | 0.024 | -0.81629 | 2.00E-06 | 0.01448 | 2.40E-02 | -0.8283 | 2.00E-06 |
| Chronic Infarctions in Subcortex regardless of size | COL4A2 | Tau | Endothelial | End.1 | -0.077737 | 0.0248621 | 0.050413 | 0.04 | 0.49617 | 0.172 | 0.09223 | 0.156 | 0.5466 | 0.132 |
| Chronic infarctions regardless of size/location | COL4A2 | Amyloid | Astrocyte | Ast.1 | -0.000935 | 0.9014161 | -0.000989 | 0.044 | 0.18868 | 2.00E-06 | -0.00527 | 4.40E-02 | 0.1877 | 2.00E-06 |
| Chronic infarctions regardless of size/location | COL4A2 | Amyloid | Astrocyte | Ast.2 | -0.042002 | 0.0050485 | -0.003397 | 0.048 | 1.67978 | 2.00E-06 | -0.00203 | 4.80E-02 | 1.6764 | 2.00E-06 |
| Chronic infarctions regardless of size/location | COL4A2 | Amyloid | Astrocyte | Ast.5 | 0.062998 | 0.0255149 | -0.001743 | 0.044 | 1.02885 | 2.00E-06 | -0.0017 | 4.40E-02 | 1.0271 | 2.00E-06 |
| Chronic infarctions regardless of size/location | COL4A2 | Amyloid | Fibroblast | Fib.2 | -0.245029 | 0.0936047 | 0.091923 | 0.016 | 0.91477 | 0.008 | 0.09131 | 2.40E-02 | 1.0067 | 0.008 |
| Chronic infarctions regardless of size/location | COL4A2 | Tau | Astrocyte | Ast.2 | -0.042002 | 0.0050485 | 0.004575 | 0.008 | 3.4504 | 2.00E-06 | 0.00132 | 8.00E-03 | 3.455 | 2.00E-06 |
| Chronic infarctions regardless of size/location | COL4A2 | Tau | Astrocyte | Ast.5 | 0.062998 | 0.0255149 | -0.005274 | 2.00E-06 | 1.39803 | 2.00E-06 | -0.00379 | 2.00E-06 | 1.3928 | 2.00E-06 |
| Chronic infarctions regardless of size/location | COL4A2 | Tau | Endothelial | End.1 | -0.077737 | 0.0248621 | 0.045296 | 0.04 | 1.49475 | 2.00E-06 | 0.02941 | 0.04 | 1.54 | 2.00E-06 |
| Chronic infarctions regardless of size/location | COL4A2 | Tau | Endothelial | End.4 | -0.031269 | 0.5256832 | 0.072435 | 0.012 | 0.41896 | 0.24 | 0.14741 | 0.188 | 0.4914 | 0.176 |
| Subacute Infarctions in Brainstem regardless of si[illegible] | COL4A2 | Tau | Endothelial | End.4 | -0.031269 | 0.5256832 | -0.176243 | 0.028 | -0.6586 | 0.424 | 0.21111 | 0.332 | -0.8348 | 0.312 |
| Subacute Infarctions in Cortex regardless of size | COL4A2 | Tau | Astrocyte | Ast.6 | 0.1368 | 1.37E-07 | -0.019905 | 0.04 | -1.29796 | 2.00E-06 | 0.0151 | 0.04 | -1.3179 | 2.00E-06 |
| Subacute Infarctions in Subcortex regardless of si[illegible] | COL4A2 | Amyloid | SMC | SMC.1 | -0.435166 | 0.074624 | -0.216462 | 0.012 | -1.67895 | 2.00E-06 | 0.1142 | 1.20E-02 | -1.8954 | 2.00E-06 |
| Subacute Infarctions in Subcortex regardless of si[illegible] | COL4A2 | Tau | Astrocyte | Ast.5 | 0.062998 | 0.0255149 | 0.011763 | 0.004 | 1.35916 | 2.00E-06 | 0.00858 | 4.00E-03 | 1.3709 | 2.00E-06 |
| Subacute Infarctions in Subcortex regardless of si[illegible] | COL4A2 | Tau | SMC | SMC.1 | -0.435166 | 0.074624 | 0.118512 | 0.016 | 0.28553 | 0.528 | 0.29332 | 0.356 | 0.404 | 0.356 |
| Subacute Infarctions regardless of size/location | COL4A2 | Tau | Astrocyte | Ast.5 | 0.062998 | 0.0255149 | 0.009008 | 0.004 | 1.1753 | 2.00E-06 | 0.00761 | 4.00E-03 | 1.1843 | 2.00E-06 |
| Infarctions in Cortex regardless of size/age | COL4A2 | Amyloid | Astrocyte | Ast.1 | -0.000935 | 0.9014161 | -0.001618 | 0.004 | 1.04468 | 2.00E-06 | -0.00155 | 4.00E-03 | 1.0431 | 2.00E-06 |
| Infarctions in Cortex regardless of size/age | COL4A2 | Tau | Astrocyte | Ast.5 | 0.062998 | 0.0255149 | -0.003362 | 0.032 | 1.87134 | 2.00E-06 | -0.0018 | 3.20E-02 | 1.868 | 2.00E-06 |
| Infarctions in Cortex regardless of size/age | COL4A2 | Tau | Astrocyte | Ast.8 | -0.075723 | 0.2616564 | 0.037772 | 0.044 | -6.52609 | 2.00E-06 | -0.00582 | 4.40E-02 | -6.4883 | 2.00E-06 |

| | | | | | | | | | | | | | | |
|---|---|---|---|---|---|---|---|---|---|---|---|---|---|---|
| Infarctions in Subcortex regardless of size/age | COL4A2 | Amyloid | SMC | SMC.1 | -0.435166 | 0.074624 | -0.145048 | 0.048 | -3.13548 | 2.00E-06 | 0.04421 | 4.80E-02 | -3.2805 | 2.00E-06 |
| Infarctions in Subcortex regardless of size/age | COL4A2 | Tau | Astrocyte | Ast.2 | -0.042002 | 0.0050485 | 0.005432 | 0.012 | 0.35315 | 2.00E-06 | 0.01515 | 1.20E-02 | 0.3586 | 2.00E-06 |
| Infarctions in Subcortex regardless of size/age | COL4A2 | Tau | Astrocyte | Ast.5 | 0.062998 | 0.0255149 | 0.003016 | 0.028 | 2.13217 | 2.00E-06 | 0.00141 | 2.80E-02 | 2.1352 | 2.00E-06 |
| Infarctions in Subcortex regardless of size/age | COL4A2 | Tau | Endothelial | End.1 | -0.077737 | 0.0248621 | 0.049384 | 0.04 | 0.34568 | 0.328 | 0.125 | 0.284 | 0.3951 | 0.268 |
| Gross Acute Infarctions in Cortex | CALD1 | Pathological AD | Astrocyte | Ast.1 | 0.014155 | 0.0727729 | 0.000329 | 0.004 | -0.14922 | 2.00E-06 | -0.00221 | 4.00E-03 | -0.1489 | 2.00E-06 |
| Gross Acute Infarctions in Cortex | CALD1 | Pathological AD | Astrocyte | Ast.5 | -0.041326 | 0.0037072 | -0.001149 | 2.00E-06 | -0.23589 | 2.00E-06 | 0.00485 | 2.00E-06 | -0.2372 | 2.00E-06 |
| Gross Acute Infarctions in Cortex | CALD1 | Pathological AD | Astrocyte | Ast.10 | -0.010752 | 0.6156192 | 0.004918 | 0.004 | -0.05937 | 0.116 | -0.08829 | 0.124 | -0.0557 | 0.12 |
| Gross Acute Infarctions in Cortex | CALD1 | Pathological AD | Oligodendrocytes | Oli.4 | 0.095207 | 2.49E-08 | 0.000138 | 0.012 | -0.51346 | 2.00E-06 | -0.00027 | 1.20E-02 | -0.5111 | 2.00E-06 |
| Gross Acute Infarctions in Cortex | CALD1 | Pathological AD | Oligodendrocytes | Oli.10 | -0.011106 | 0.1407259 | -0.000451 | 2.00E-06 | -0.31949 | 2.00E-06 | 0.00141 | 2.00E-06 | -0.32 | 2.00E-06 |
| Gross Acute Infarctions in Cortex | CALD1 | Pathological AD | Inhibitory Neuron | Inh.2 | -0.001096 | 0.9543969 | 0.001522 | 0.012 | -0.09245 | 2.00E-06 | -0.01672 | 1.20E-02 | -0.091 | 2.00E-06 |
| Gross Acute Infarctions in Cortex | CALD1 | Pathological AD | Inhibitory Neuron | Inh.6 | 0.006364 | 0.6438658 | 0.000421 | 0.016 | -0.09824 | 2.00E-06 | -0.00431 | 1.60E-02 | -0.0978 | 2.00E-06 |
| Gross Acute Infarctions in Cortex | CALD1 | Pathological AD | Inhibitory Neuron | Inh.10 | 0.006319 | 0.5820218 | 0.000506 | 0.016 | -0.11544 | 2.00E-06 | -0.0044 | 1.60E-02 | -0.115 | 2.00E-06 |
| Gross Acute Infarctions in Cortex | CALD1 | Pathological AD | Inhibitory Neuron | Inh.15 | 0.012141 | 0.1454146 | 0.004637 | 2.00E-06 | -0.08451 | 2.00E-06 | -0.05792 | 2.00E-06 | -0.0801 | 2.00E-06 |
| Gross Acute Infarctions in Cortex | CALD1 | Pathological AD | Inhibitory Neuron | Inh.16 | -0.006763 | 0.541546 | 0.00165 | 2.00E-06 | -0.11701 | 2.00E-06 | -0.01429 | 2.00E-06 | -0.1155 | 2.00E-06 |
| Gross Acute Infarctions any location | CALD1 | Pathological AD | Astrocyte | Ast.1 | 0.014155 | 0.0727729 | 0.00023 | 0.012 | -0.12659 | 2.00E-06 | -0.00182 | 1.20E-02 | -0.1264 | 2.00E-06 |
| Gross Acute Infarctions any location | CALD1 | Pathological AD | Astrocyte | Ast.5 | -0.041326 | 0.0037072 | 0.000791 | 0.012 | -0.14049 | 2.00E-06 | -0.00566 | 1.20E-02 | -0.1397 | 2.00E-06 |
| Gross Acute Infarctions any location | CALD1 | Pathological AD | Astrocyte | Ast.10 | -0.010752 | 0.6156192 | 0.004918 | 0.004 | -0.05937 | 0.116 | -0.08829 | 0.124 | -0.0557 | 0.12 |
| Gross Acute Infarctions any location | CALD1 | Pathological AD | Oligodendrocytes | Oli.4 | 0.095207 | 2.49E-08 | 0.000174 | 0.016 | -0.50803 | 2.00E-06 | -0.00034 | 1.60E-02 | -0.5059 | 2.00E-06 |
| Gross Acute Infarctions any location | CALD1 | Pathological AD | Oligodendrocytes | Oli.10 | -0.011106 | 0.1407259 | -0.000417 | 0.004 | -0.25637 | 2.00E-06 | 0.00162 | 4.00E-03 | -0.2568 | 2.00E-06 |
| Gross Acute Infarctions any location | CALD1 | Pathological AD | Inhibitory Neuron | Inh.2 | -0.001096 | 0.9543969 | 0.00196 | 2.00E-06 | -0.05102 | 0.008 | -0.03989 | 8.00E-03 | -0.0491 | 0.008 |
| Gross Acute Infarctions any location | CALD1 | Pathological AD | Inhibitory Neuron | Inh.6 | 0.006364 | 0.6438658 | 0.000348 | 0.02 | -0.08406 | 2.00E-06 | -0.00416 | 0.02 | -0.0837 | 2.00E-06 |
| Gross Acute Infarctions any location | CALD1 | Pathological AD | Inhibitory Neuron | Inh.10 | 0.006319 | 0.5820218 | 0.000564 | 0.016 | -0.07293 | 2.00E-06 | -0.00779 | 1.60E-02 | -0.0724 | 2.00E-06 |
| Gross Acute Infarctions any location | CALD1 | Pathological AD | Inhibitory Neuron | Inh.11 | -0.012564 | 0.5386241 | 0.001049 | 0.028 | -0.11549 | 2.00E-06 | -0.00917 | 2.80E-02 | -0.1145 | 2.00E-06 |
| Gross Acute Infarctions any location | CALD1 | Pathological AD | Inhibitory Neuron | Inh.12 | 0.008658 | 0.6149502 | 0.001376 | 0.012 | -0.06251 | 2.00E-06 | -0.02249 | 1.20E-02 | -0.0612 | 2.00E-06 |
| Gross Acute Infarctions any location | CALD1 | Pathological AD | Inhibitory Neuron | Inh.15 | 0.012141 | 0.1454146 | 0.004236 | 2.00E-06 | -0.05723 | 2.00E-06 | -0.0797 | 2.00E-06 | -0.0531 | 2.00E-06 |
| Gross Acute Infarctions any location | CALD1 | Pathological AD | Inhibitory Neuron | Inh.16 | -0.006763 | 0.541546 | 0.001718 | 2.00E-06 | -0.08854 | 2.00E-06 | -0.01977 | 2.00E-06 | -0.0869 | 2.00E-06 |
| Gross Chronic Infarctions in Brainstem | CALD1 | Pathological AD | Oligodendrocytes | Oli.5 | -0.021933 | 0.5780774 | 0.00825 | 0.008 | -0.17373 | 2.00E-06 | -0.04972 | 1.20E-02 | -0.1659 | 0.004 |
| Gross Chronic Infarctions in Brainstem | CALD1 | Pathological AD | Inhibitory Neuron | Inh.15 | 0.012141 | 0.1454146 | 0.002237 | 0.016 | -0.09096 | 2.00E-06 | -0.02519 | 1.60E-02 | -0.0888 | 2.00E-06 |
| Gross chronic infarctions in cortex | CALD1 | Pathological AD | Astrocyte | Ast.1 | 0.014155 | 0.0727729 | 0.000143 | 0.012 | 0.1355 | 2.00E-06 | 0.00105 | 1.20E-02 | 0.1357 | 2.00E-06 |
| Gross chronic infarctions in cortex | CALD1 | Pathological AD | Endothelial | End.1 | -0.07079 | 0.0481156 | 0.003688 | 0.036 | 0.13097 | 2.00E-06 | 0.02722 | 3.60E-02 | 0.1355 | 2.00E-06 |
| Gross chronic infarctions in cortex | CALD1 | Pathological AD | Endothelial | End.3 | -0.118087 | 0.0009592 | 0.011846 | 2.00E-06 | 0.08484 | 0.016 | 0.12036 | 4.00E-03 | 0.0984 | 0.004 |
| Gross chronic infarctions in cortex | CALD1 | Pathological AD | Pericytes | Peri.1 | 0.023819 | 0.8834961 | 0.008002 | 0.04 | 0.08094 | 0.112 | 0.08906 | 0.108 | 0.0898 | 0.076 |
| Gross chronic infarctions in cortex | CALD1 | Pathological AD | Oligodendrocytes | Oli.1 | -0.01883 | 0.3882736 | 0.00073 | 0.048 | 0.18018 | 2.00E-06 | 0.00403 | 4.80E-02 | 0.1813 | 2.00E-06 |
| Gross chronic infarctions in cortex | CALD1 | Pathological AD | Oligodendrocytes | Oli.12 | 0.031559 | 0.0044031 | 0.000353 | 0.016 | 0.08707 | 2.00E-06 | 0.00403 | 1.60E-02 | 0.0875 | 2.00E-06 |

| | | | | | | | | | | | | | | |
|---|---|---|---|---|---|---|---|---|---|---|---|---|---|---|
| Gross chronic infarctions in cortex | CALD1 | Pathological AD | Inhibitory Neuron | Inh.15 | 0.012141 | 0.1454146 | 0.001143 | 0.004 | 0.08607 | 2.00E-06 | 0.01309 | 4.00E-03 | 0.0873 | 2.00E-06 |
| Gross chronic infarctions in subcortex | CALD1 | Pathological AD | Astrocyte | Ast.5 | -0.041326 | 0.0037072 | -0.000851 | 2.00E-06 | 0.11439 | 2.00E-06 | -0.0075 | 2.00E-06 | 0.1135 | 2.00E-06 |
| Gross chronic infarctions in subcortex | CALD1 | Pathological AD | Endothelial | End.3 | -0.118087 | 0.0009592 | 0.009217 | 2.00E-06 | 0.09079 | 2.00E-06 | 0.091 | 2.00E-06 | 0.1013 | 2.00E-06 |
| Gross chronic infarctions in subcortex | CALD1 | Pathological AD | Macrophages | Macrophag | 0.117447 | 0.5975522 | 0.004871 | 0.012 | 0.0716 | 2.00E-06 | 0.06339 | 1.20E-02 | 0.0768 | 2.00E-06 |
| Gross chronic infarctions in subcortex | CALD1 | Pathological AD | Macrophages | Macrophag | 0.117447 | 0.5975522 | 0.004871 | 0.012 | 0.0716 | 2.00E-06 | 0.06339 | 1.20E-02 | 0.0768 | 2.00E-06 |
| Gross chronic infarctions in subcortex | CALD1 | Pathological AD | Oligodendrocytes | Oli.12 | 0.031559 | 0.0044031 | 0.000205 | 0.02 | 0.0715 | 2.00E-06 | 0.00286 | 0.02 | 0.0717 | 2.00E-06 |
| Gross chronic infarctions in subcortex | CALD1 | Pathological AD | Inhibitory Neuron | Inh.12 | 0.008658 | 0.6149502 | -0.000562 | 0.044 | 0.0819 | 2.00E-06 | -0.00692 | 4.40E-02 | 0.0813 | 2.00E-06 |
| Gross chronic infarctions in subcortex | CALD1 | Pathological AD | Inhibitory Neuron | Inh.14 | -0.193466 | 0.0032097 | -0.003305 | 2.00E-06 | 0.18622 | 2.00E-06 | -0.01842 | 2.00E-06 | 0.1794 | 2.00E-06 |
| Gross chronic infarctions in subcortex | CALD1 | Pathological AD | Inhibitory Neuron | Inh.15 | 0.012141 | 0.1454146 | -0.001033 | 0.008 | 0.08058 | 2.00E-06 | -0.013 | 8.00E-03 | 0.0795 | 2.00E-06 |
| Gross chronic infarctions regardless of location | CALD1 | Pathological AD | Astrocyte | Ast.5 | -0.041326 | 0.0037072 | -0.000514 | 0.012 | 0.04607 | 2.00E-06 | -0.01128 | 1.20E-02 | 0.0455 | 2.00E-06 |
| Gross chronic infarctions regardless of location | CALD1 | Pathological AD | Endothelial | End.3 | -0.118087 | 0.0009592 | 0.00769 | 2.00E-06 | 0.0979 | 2.00E-06 | 0.0721 | 2.00E-06 | 0.1067 | 2.00E-06 |
| Gross chronic infarctions regardless of location | CALD1 | Pathological AD | Macrophages | Macrophag | 0.117447 | 0.5975522 | 0.004546 | 0.016 | 0.04816 | 0.02 | 0.08593 | 2.80E-02 | 0.0529 | 0.012 |
| Gross chronic infarctions regardless of location | CALD1 | Pathological AD | Macrophages | Macrophag | 0.117447 | 0.5975522 | 0.004546 | 0.016 | 0.04816 | 0.02 | 0.08593 | 2.80E-02 | 0.0529 | 0.012 |
| Gross chronic infarctions regardless of location | CALD1 | Pathological AD | Pericytes | Peri.1 | 0.023819 | 0.8834961 | 0.006563 | 0.028 | 0.0128 | 0.724 | 0.33744 | 0.56 | 0.0194 | 0.572 |
| Gross chronic infarctions regardless of location | CALD1 | Pathological AD | Oligodendrocytes | Oli.10 | -0.011106 | 0.1407259 | 0.000159 | 0.012 | 0.10377 | 2.00E-06 | 0.00153 | 1.20E-02 | 0.1039 | 2.00E-06 |
| Gross chronic infarctions regardless of location | CALD1 | Pathological AD | Oligodendrocytes | Oli.12 | 0.031559 | 0.0044031 | 0.000316 | 0.016 | 0.05431 | 2.00E-06 | 0.00578 | 1.60E-02 | 0.0547 | 2.00E-06 |
| Gross chronic infarctions regardless of location | CALD1 | Pathological AD | Inhibitory Neuron | Inh.14 | -0.193466 | 0.0032097 | -0.00317 | 2.00E-06 | 0.18154 | 2.00E-06 | -0.01809 | 2.00E-06 | 0.1752 | 2.00E-06 |
| Gross chronic infarctions regardless of location | CALD1 | Pathological AD | Inhibitory Neuron | Inh.15 | 0.012141 | 0.1454146 | -0.000835 | 0.008 | 0.05846 | 2.00E-06 | -0.0145 | 8.00E-03 | 0.0576 | 2.00E-06 |
| Gross subacute infarctions in cortex | CALD1 | Pathological AD | Astrocyte | Ast.5 | -0.041326 | 0.0037072 | 0.00184 | 2.00E-06 | 0.15289 | 2.00E-06 | 0.01186 | 2.00E-06 | 0.1551 | 2.00E-06 |
| Gross subacute infarctions in cortex | CALD1 | Pathological AD | Astrocyte | Ast.10 | -0.010752 | 0.6156192 | 0.00157 | 2.00E-06 | 0.07128 | 2.00E-06 | 0.02114 | 2.00E-06 | 0.0743 | 2.00E-06 |
| Gross subacute infarctions in cortex | CALD1 | Pathological AD | Oligodendrocytes | Oli.10 | -0.011106 | 0.1407259 | -0.000729 | 2.00E-06 | -0.03859 | 2.00E-06 | 0.01855 | 2.00E-06 | -0.0393 | 2.00E-06 |
| Gross subacute infarctions in cortex | CALD1 | Pathological AD | Inhibitory Neuron | Inh.10 | 0.006319 | 0.5820218 | 0.000297 | 0.024 | 0.07243 | 2.00E-06 | 0.00409 | 2.40E-02 | 0.0728 | 2.00E-06 |
| Gross subacute infarctions in cortex | CALD1 | Pathological AD | Inhibitory Neuron | Inh.11 | -0.012564 | 0.5386241 | 0.001037 | 0.028 | 0.02403 | 0.208 | 0.04133 | 0.196 | 0.0251 | 0.168 |
| Gross subacute infarctions in cortex | CALD1 | Pathological AD | Inhibitory Neuron | Inh.15 | 0.012141 | 0.1454146 | 0.002485 | 2.00E-06 | 0.0534 | 2.00E-06 | 0.04435 | 2.00E-06 | 0.056 | 2.00E-06 |
| Gross subacute infarctions in cortex | CALD1 | Pathological AD | Inhibitory Neuron | Inh.16 | -0.006763 | 0.541546 | 0.001154 | 2.00E-06 | 0.03919 | 0.004 | 0.02857 | 4.00E-03 | 0.0404 | 0.004 |
| Gross Subacute Infarctions in Subcortex | CALD1 | Pathological AD | Astrocyte | Ast.2 | 0.092114 | 1.39E-09 | -0.000411 | 0.036 | 0.2996 | 2.00E-06 | -0.00138 | 3.60E-02 | 0.2988 | 2.00E-06 |
| Gross Subacute Infarctions in Subcortex | CALD1 | Pathological AD | Astrocyte | Ast.6 | -0.154321 | 1.89E-08 | -0.001541 | 0.04 | 0.11024 | 2.00E-06 | -0.01426 | 0.04 | 0.1081 | 2.00E-06 |
| Gross Subacute Infarctions in Subcortex | CALD1 | Pathological AD | Oligodendrocytes | Oli.2 | 0.003272 | 0.7651719 | 0.001152 | 2.00E-06 | -0.04253 | 2.00E-06 | -0.02779 | 2.00E-06 | -0.0414 | 2.00E-06 |
| Gross Subacute Infarctions in Subcortex | CALD1 | Pathological AD | Oligodendrocytes | Oli.12 | 0.031559 | 0.0044031 | 0.000321 | 0.036 | 0.03421 | 2.00E-06 | 0.0093 | 3.60E-02 | 0.0345 | 2.00E-06 |
| Gross Subacute Infarctions any location | CALD1 | Pathological AD | Astrocyte | Ast.5 | -0.041326 | 0.0037072 | 0.001068 | 2.00E-06 | 0.21884 | 2.00E-06 | 0.00485 | 2.00E-06 | 0.2203 | 2.00E-06 |
| Gross Subacute Infarctions any location | CALD1 | Pathological AD | Endothelial | End.1 | -0.07079 | 0.0481156 | -0.007204 | 0.024 | 0.04099 | 0.296 | -0.21546 | 0.38 | 0.0334 | 0.356 |
| Gross Subacute Infarctions any location | CALD1 | Pathological AD | Macrophages | Macrophag | 0.117447 | 0.5975522 | -0.003718 | 0.04 | 0.05298 | 0.112 | -0.0758 | 0.18 | 0.049 | 0.148 |
| Gross Subacute Infarctions any location | CALD1 | Pathological AD | Oligodendrocytes | Oli.10 | -0.011106 | 0.1407259 | -0.00052 | 2.00E-06 | -0.05977 | 2.00E-06 | 0.00863 | 2.00E-06 | -0.0603 | 2.00E-06 |
| Gross Subacute Infarctions any location | CALD1 | Pathological AD | Inhibitory Neuron | Inh.15 | 0.012141 | 0.1454146 | 0.001502 | 2.00E-06 | 0.03241 | 2.00E-06 | 0.04423 | 2.00E-06 | 0.034 | 2.00E-06 |

| | | | | | | | | | | | | | | |
|---|---|---|---|---|---|---|---|---|---|---|---|---|---|---|
| Gross Subacute Infarctions any location | CALD1 | Pathological AD | Inhibitory Neuron | Inh.16 | -0.006763 | 0.541546 | 0.000759 | 0.012 | -0.0025 | 0.868 | -0.43496 | 0.912 | -0.0017 | 0.908 |
| Gross Infarctions in Brainstem regardless of age | CALD1 | Pathological AD | Astrocyte | Ast.1 | 0.014155 | 0.0727729 | -0.000253 | 0.012 | -0.19917 | 2.00E-06 | 0.00127 | 1.20E-02 | -0.1994 | 2.00E-06 |
| Gross Infarctions in Brainstem regardless of age | CALD1 | Pathological AD | Oligodendrocytes | Oli.5 | -0.021933 | 0.5780774 | 0.006325 | 0.024 | -0.18491 | 2.00E-06 | -0.03535 | 2.40E-02 | -0.1789 | 2.00E-06 |
| Gross Infarctions in Brainstem regardless of age | CALD1 | Pathological AD | Oligodendrocytes | Oli.10 | -0.011106 | 0.1407259 | -0.000292 | 0.036 | 0.01001 | 0.188 | -0.03009 | 0.24 | 0.0097 | 0.204 |
| Gross Infarctions in Brainstem regardless of age | CALD1 | Pathological AD | Inhibitory Neuron | Inh.15 | 0.012141 | 0.1454146 | 0.002388 | 0.004 | -0.10755 | 2.00E-06 | -0.02268 | 4.00E-03 | -0.1053 | 2.00E-06 |
| Gross Infarctions in Cortex regardless of age | CALD1 | Pathological AD | Astrocyte | Ast.1 | 0.014155 | 0.0727729 | 0.000151 | 0.012 | 0.08532 | 2.00E-06 | 0.00177 | 1.20E-02 | 0.0855 | 2.00E-06 |
| Gross Infarctions in Cortex regardless of age | CALD1 | Pathological AD | Astrocyte | Ast.6 | -0.154321 | 1.89E-08 | 0.000961 | 0.048 | -0.24214 | 2.00E-06 | -0.00398 | 4.80E-02 | -0.2415 | 2.00E-06 |
| Gross Infarctions in Cortex regardless of age | CALD1 | Pathological AD | Endothelial | End.3 | -0.118087 | 0.0009592 | 0.008074 | 0.004 | 0.03098 | 0.36 | 0.20497 | 0.264 | 0.0394 | 0.26 |
| Gross Infarctions in Cortex regardless of age | CALD1 | Pathological AD | Oligodendrocytes | Oli.9 | 0.00696 | 0.7332901 | -0.00101 | 0.004 | 0.12815 | 2.00E-06 | -0.00795 | 4.00E-03 | 0.127 | 2.00E-06 |
| Gross Infarctions in Cortex regardless of age | CALD1 | Pathological AD | Oligodendrocytes | Oli.10 | -0.011106 | 0.1407259 | -0.000241 | 2.00E-06 | 0.05511 | 2.00E-06 | -0.00439 | 2.00E-06 | 0.0549 | 2.00E-06 |
| Gross Infarctions in Cortex regardless of age | CALD1 | Pathological AD | Oligodendrocytes | Oli.12 | 0.031559 | 0.0044031 | 0.000292 | 0.012 | 0.06076 | 2.00E-06 | 0.00478 | 1.20E-02 | 0.0611 | 2.00E-06 |
| Gross Infarctions in Cortex regardless of age | CALD1 | Pathological AD | Oligodendrocytes | Oli.13 | 0.067172 | 5.56E-06 | 0.000295 | 0.032 | 0.08059 | 2.00E-06 | 0.00364 | 3.20E-02 | 0.0809 | 2.00E-06 |
| Gross Infarctions in Cortex regardless of age | CALD1 | Pathological AD | Inhibitory Neuron | Inh.2 | -0.001096 | 0.9543969 | 0.000629 | 0.012 | 0.07671 | 2.00E-06 | 0.00813 | 1.20E-02 | 0.0774 | 2.00E-06 |
| Gross Infarctions in Cortex regardless of age | CALD1 | Pathological AD | Inhibitory Neuron | Inh.10 | 0.006319 | 0.5820218 | 0.000169 | 0.024 | 0.08467 | 2.00E-06 | 0.00199 | 2.40E-02 | 0.0849 | 2.00E-06 |
| Gross Infarctions in Cortex regardless of age | CALD1 | Pathological AD | Inhibitory Neuron | Inh.12 | 0.008658 | 0.6149502 | 0.000558 | 0.028 | 0.06822 | 2.00E-06 | 0.00811 | 2.80E-02 | 0.0688 | 2.00E-06 |
| Gross Infarctions in Cortex regardless of age | CALD1 | Pathological AD | Inhibitory Neuron | Inh.15 | 0.012141 | 0.1454146 | 0.002249 | 2.00E-06 | 0.07061 | 2.00E-06 | 0.0308 | 2.00E-06 | 0.073 | 2.00E-06 |
| Gross Infarctions in Cortex regardless of age | CALD1 | Pathological AD | Inhibitory Neuron | Inh.16 | -0.006763 | 0.541546 | 0.000766 | 2.00E-06 | 0.08081 | 2.00E-06 | 0.00937 | 2.00E-06 | 0.0817 | 2.00E-06 |
| Gross infarctions in subcortex regardless of age | CALD1 | Pathological AD | Endothelial | End.3 | -0.118087 | 0.0009592 | 0.007481 | 2.00E-06 | 0.07273 | 0.008 | 0.0924 | 8.00E-03 | 0.081 | 0.008 |
| Gross infarctions in subcortex regardless of age | CALD1 | Pathological AD | Oligodendrocytes | Oli.2 | 0.003272 | 0.7651719 | 0.000343 | 0.012 | 0.04396 | 2.00E-06 | 0.00774 | 1.20E-02 | 0.0443 | 2.00E-06 |
| Gross infarctions in subcortex regardless of age | CALD1 | Pathological AD | Oligodendrocytes | Oli.12 | 0.031559 | 0.0044031 | 0.000225 | 0.016 | 0.06782 | 2.00E-06 | 0.0033 | 1.60E-02 | 0.0681 | 2.00E-06 |
| Gross infarctions in subcortex regardless of age | CALD1 | Pathological AD | Inhibitory Neuron | Inh.14 | -0.193466 | 0.0032097 | -0.004089 | 2.00E-06 | 0.24066 | 2.00E-06 | -0.0177 | 2.00E-06 | 0.231 | 2.00E-06 |
| Micro Acute Infarctions in Cortex | CALD1 | Pathological AD | Astrocyte | Ast.5 | -0.041326 | 0.0037072 | 0.00136 | 2.00E-06 | 0.23885 | 2.00E-06 | 0.00565 | 2.00E-06 | 0.2408 | 2.00E-06 |
| Micro Acute Infarctions in Cortex | CALD1 | Pathological AD | Macrophages | Macrophag | 0.117447 | 0.5975522 | 7.01E-07 | 2.00E-06 | 0.05403 | 2.00E-06 | 3.13E-06 | NA | 0.2239 | 2.00E-06 |
| Micro Acute Infarctions in Cortex | CALD1 | Pathological AD | Inhibitory Neuron | Inh.10 | 0.006319 | 0.5820218 | 0.000254 | 0.032 | 0.26594 | 2.00E-06 | 0.00095 | 3.20E-02 | 0.2665 | 2.00E-06 |
| Micro Acute Infarctions in Cortex | CALD1 | Pathological AD | Inhibitory Neuron | Inh.11 | -0.012564 | 0.5386241 | 0.00064 | 0.036 | 0.25929 | 2.00E-06 | 0.00246 | 3.60E-02 | 0.2605 | 2.00E-06 |
| Micro Acute Infarctions in Cortex | CALD1 | Pathological AD | Inhibitory Neuron | Inh.15 | 0.012141 | 0.1454146 | 0.001158 | 0.02 | 0.25546 | 2.00E-06 | 0.00449 | 0.02 | 0.2577 | 2.00E-06 |
| Micro Acute Infarctions in Cortex | CALD1 | Pathological AD | Inhibitory Neuron | Inh.16 | -0.006763 | 0.541546 | 0.000946 | 2.00E-06 | 0.23689 | 2.00E-06 | 0.00397 | 2.00E-06 | 0.2386 | 2.00E-06 |
| Micro Acute Infarctions in Subcortex | CALD1 | Pathological AD | Inhibitory Neuron | Inh.2 | -0.001096 | 0.9543969 | 0.002261 | 0.016 | -0.07438 | 0.008 | -0.0313 | 2.40E-02 | -0.0722 | 0.008 |
| Micro Acute Infarctions in Subcortex | CALD1 | Pathological AD | Inhibitory Neuron | Inh.10 | 0.006319 | 0.5820218 | 0.000618 | 0.016 | -0.05079 | 0.004 | -0.01231 | 0.02 | -0.0502 | 0.004 |
| Micro Acute Infarctions regardless of location | CALD1 | Pathological AD | Astrocyte | Ast.1 | 0.014155 | 0.0727729 | -0.000597 | 0.008 | -0.01226 | 0.424 | 0.04647 | 0.408 | -0.0129 | 0.408 |
| Micro Acute Infarctions regardless of location | CALD1 | Pathological AD | Astrocyte | Ast.5 | -0.041326 | 0.0037072 | 0.001307 | 2.00E-06 | 0.24012 | 2.00E-06 | 0.0054 | 2.00E-06 | 0.242 | 2.00E-06 |
| Micro Acute Infarctions regardless of location | CALD1 | Pathological AD | Macrophages | Macrophag | 0.117447 | 0.5975522 | 7.01E-07 | 2.00E-06 | 0.05403 | 2.00E-06 | 3.13E-06 | NA | 0.2239 | 2.00E-06 |
| Micro Acute Infarctions regardless of location | CALD1 | Pathological AD | Oligodendrocytes | Oli.1 | -0.01883 | 0.3882736 | 0.001248 | 2.00E-06 | 0.2432 | 2.00E-06 | 0.00507 | 2.00E-06 | 0.2459 | 2.00E-06 |
| Micro Acute Infarctions regardless of location | CALD1 | Pathological AD | Oligodendrocytes | Oli.12 | 0.031559 | 0.0044031 | 0.000445 | 0.028 | 0.10602 | 2.00E-06 | 0.00418 | 2.80E-02 | 0.1066 | 2.00E-06 |

| | | | | | | | | | | | | | | |
|---|---|---|---|---|---|---|---|---|---|---|---|---|---|---|
| Micro Acute Infarctions regardless of location | CALD1 | Pathological AD | Inhibitory Neuron | Inh.10 | 0.006319 | 0.5820218 | 0.000346 | 0.028 | 0.0958 | 2.00E-06 | 0.0036 | 2.80E-02 | 0.0962 | 2.00E-06 |
| Micro Acute Infarctions regardless of location | CALD1 | Pathological AD | Inhibitory Neuron | Inh.15 | 0.012141 | 0.1454146 | 0.001687 | 0.024 | 0.09268 | 2.00E-06 | 0.01784 | 2.40E-02 | 0.0946 | 2.00E-06 |
| Micro Chronic Infarctions in Cortex | CALD1 | Pathological AD | Endothelial | End.1 | -0.07079 | 0.0481156 | 0.004637 | 0.048 | 0.02695 | 0.464 | 0.14612 | 0.4 | 0.0317 | 0.384 |
| Micro Chronic Infarctions in Cortex | CALD1 | Pathological AD | Endothelial | End.3 | -0.118087 | 0.0009592 | 0.013651 | 2.00E-06 | -0.00975 | 0.808 | 3.65551 | 0.908 | 0.0037 | 0.908 |
| Micro Chronic Infarctions in Cortex | CALD1 | Pathological AD | Inhibitory Neuron | Inh.12 | 0.008658 | 0.6149502 | -0.000911 | 0.024 | 0.02155 | 0.112 | -0.04417 | 0.152 | 0.0206 | 0.128 |
| Micro Chronic Infarctions in Cortex | CALD1 | Pathological AD | Inhibitory Neuron | Inh.15 | 0.012141 | 0.1454146 | 0.000814 | 0.028 | -0.00119 | 0.896 | -2.13736 | 0.984 | -0.0004 | 0.98 |
| Micro Chronic Infarctions in Subcortex | CALD1 | Pathological AD | Astrocyte | Ast.5 | -0.041326 | 0.0037072 | 0.000715 | 0.004 | 0.13551 | 2.00E-06 | 0.00525 | 4.00E-03 | 0.1363 | 2.00E-06 |
| Micro Chronic Infarctions in Subcortex | CALD1 | Pathological AD | Astrocyte | Ast.6 | -0.154321 | 1.89E-08 | -0.002621 | 0.032 | 0.00968 | 0.492 | -0.3744 | 0.624 | 0.007 | 0.632 |
| Micro Chronic Infarctions in Subcortex | CALD1 | Pathological AD | Endothelial | End.3 | -0.118087 | 0.0009592 | 0.011807 | 2.00E-06 | 0.06278 | 0.1 | 0.15581 | 0.06 | 0.0758 | 0.06 |
| Micro Chronic Infarctions in Subcortex | CALD1 | Pathological AD | Oligodendrocytes | Oli.1 | -0.01883 | 0.3882736 | -0.00134 | 0.012 | 0.01184 | 0.4 | -0.12788 | 0.472 | 0.0105 | 0.46 |
| Micro Chronic Infarctions in Subcortex | CALD1 | Pathological AD | Oligodendrocytes | Oli.2 | 0.003272 | 0.7651719 | -0.000676 | 2.00E-06 | 0.02335 | 2.00E-06 | -0.02983 | 2.00E-06 | 0.0226 | 2.00E-06 |
| Micro Chronic Infarctions in Subcortex | CALD1 | Pathological AD | Inhibitory Neuron | Inh.11 | -0.012564 | 0.5386241 | 0.000846 | 0.02 | -0.02699 | 0.04 | -0.03232 | 6.40E-02 | -0.0262 | 0.044 |
| Micro Chronic Infarctions in Subcortex | CALD1 | Pathological AD | Inhibitory Neuron | Inh.15 | 0.012141 | 0.1454146 | 0.0008 | 0.048 | -0.00883 | 0.248 | -0.09956 | 0.348 | -0.008 | 0.3 |
| Micro Chronic Infarctions in Subcortex | CALD1 | Pathological AD | Inhibitory Neuron | Inh.16 | -0.006763 | 0.541546 | 0.000557 | 0.036 | 0.04224 | 2.00E-06 | 0.01301 | 3.60E-02 | 0.0428 | 2.00E-06 |
| Chronic microinfarcts (regardless of location) | CALD1 | Pathological AD | Astrocyte | Ast.6 | -0.154321 | 1.89E-08 | -0.001753 | 2.00E-06 | 0.14684 | 2.00E-06 | -0.01216 | 2.00E-06 | 0.1442 | 2.00E-06 |
| Chronic microinfarcts (regardless of location) | CALD1 | Pathological AD | Endothelial | End.3 | -0.118087 | 0.0009592 | 0.014289 | 2.00E-06 | 0.03211 | 0.304 | 0.30379 | 0.108 | 0.047 | 0.108 |
| Chronic microinfarcts (regardless of location) | CALD1 | Pathological AD | Oligodendrocytes | Oli.2 | 0.003272 | 0.7651719 | -0.000347 | 0.02 | 0.04001 | 2.00E-06 | -0.00874 | 0.02 | 0.0396 | 2.00E-06 |
| Chronic microinfarcts (regardless of location) | CALD1 | Pathological AD | Inhibitory Neuron | Inh.15 | 0.012141 | 0.1454146 | 0.000939 | 2.00E-06 | 0.02506 | 2.00E-06 | 0.03607 | 2.00E-06 | 0.026 | 2.00E-06 |
| Chronic microinfarcts (regardless of location) | CALD1 | Pathological AD | Inhibitory Neuron | Inh.16 | -0.006763 | 0.541546 | 0.000576 | 0.008 | 0.05255 | 2.00E-06 | 0.01083 | 8.00E-03 | 0.0532 | 2.00E-06 |
| Micro subacute infarctions in cortex | CALD1 | Pathological AD | Astrocyte | Ast.5 | -0.041326 | 0.0037072 | 0.000428 | 0.036 | -0.48427 | 2.00E-06 | -0.00089 | 3.60E-02 | -0.483 | 2.00E-06 |
| Micro subacute infarctions in cortex | CALD1 | Pathological AD | Oligodendrocytes | Oli.5 | -0.021933 | 0.5780774 | 0.011513 | 0.012 | -0.18321 | 0.008 | -0.06684 | 2.40E-02 | -0.1723 | 0.012 |
| Micro subacute infarctions in cortex | CALD1 | Pathological AD | Oligodendrocytes | Oli.10 | -0.011106 | 0.1407259 | 0.000912 | 2.00E-06 | -0.04256 | 2.00E-06 | -0.02188 | 2.00E-06 | -0.0417 | 2.00E-06 |
| Micro subacute infarctions in cortex | CALD1 | Pathological AD | Oligodendrocytes | Oli.13 | 0.067172 | 5.56E-06 | 0.002204 | 0.036 | -0.18512 | 2.00E-06 | -0.01203 | 3.60E-02 | -0.1833 | 2.00E-06 |
| Micro subacute infarctions in cortex | CALD1 | Pathological AD | Inhibitory Neuron | Inh.6 | 0.006364 | 0.6438658 | -0.000553 | 0.04 | -0.08374 | 2.00E-06 | 0.00656 | 0.04 | -0.0843 | 2.00E-06 |
| Micro subacute infarctions in cortex | CALD1 | Pathological AD | Inhibitory Neuron | Inh.12 | 0.008658 | 0.6149502 | 0.001545 | 0.044 | -0.14231 | 2.00E-06 | -0.01097 | 4.40E-02 | -0.1409 | 2.00E-06 |
| Micro subacute infarctions in cortex | CALD1 | Pathological AD | Inhibitory Neuron | Inh.15 | 0.012141 | 0.1454146 | 0.004488 | 2.00E-06 | -0.09211 | 2.00E-06 | -0.05111 | 2.00E-06 | -0.0878 | 2.00E-06 |
| Micro subacute infarctions in cortex | CALD1 | Pathological AD | Inhibitory Neuron | Inh.16 | -0.006763 | 0.541546 | 0.001349 | 0.028 | -0.09184 | 2.00E-06 | -0.0149 | 2.80E-02 | -0.0906 | 2.00E-06 |
| Micro Subacute Infarctions in Subcortex | CALD1 | Pathological AD | Astrocyte | Ast.1 | 0.014155 | 0.0727729 | -0.000406 | 0.012 | -0.05429 | 2.00E-06 | 0.00743 | 1.20E-02 | -0.0547 | 2.00E-06 |
| Micro Subacute Infarctions in Subcortex | CALD1 | Pathological AD | Astrocyte | Ast.2 | 0.092114 | 1.39E-09 | 3.56E-05 | 0.024 | -0.63503 | 2.00E-06 | -5.61E-05 | 2.40E-02 | -0.6343 | 2.00E-06 |
| Micro Subacute Infarctions in Subcortex | CALD1 | Pathological AD | Astrocyte | Ast.6 | -0.154321 | 1.89E-08 | 0.001386 | 0.024 | -0.55906 | 2.00E-06 | -0.00249 | 2.40E-02 | -0.5576 | 2.00E-06 |
| Micro Subacute Infarctions in Subcortex | CALD1 | Pathological AD | Oligodendrocytes | Oli.9 | 0.00696 | 0.7332901 | -0.001481 | 0.028 | -0.16151 | 2.00E-06 | 0.00909 | 2.80E-02 | -0.163 | 2.00E-06 |
| Micro Subacute Infarctions in Subcortex | CALD1 | Pathological AD | Inhibitory Neuron | Inh.11 | -0.012564 | 0.5386241 | 0.001232 | 0.016 | -0.1057 | 2.00E-06 | -0.01179 | 1.60E-02 | -0.1045 | 2.00E-06 |
| Micro Subacute Infarctions in Subcortex | CALD1 | Pathological AD | Inhibitory Neuron | Inh.15 | 0.012141 | 0.1454146 | -0.001612 | 0.036 | -0.16271 | 2.00E-06 | 0.00981 | 3.60E-02 | -0.1643 | 2.00E-06 |
| Micro Subacute Infarctions in Subcortex | CALD1 | Pathological AD | Inhibitory Neuron | Inh.16 | -0.006763 | 0.541546 | 0.000904 | 0.016 | -0.08668 | 2.00E-06 | -0.01053 | 1.60E-02 | -0.0858 | 2.00E-06 |

| | | | | | | | | | | | | | | |
|---|---|---|---|---|---|---|---|---|---|---|---|---|---|---|
| Micro subacute infarctions regardless of location | CALD1 | Pathological AD | Astrocyte | Ast.1 | 0.014155 | 0.0727729 | -0.000386 | 0.008 | 0.00274 | 0.708 | -0.16407 | 0.752 | 0.0024 | 0.744 |
| Micro subacute infarctions regardless of location | CALD1 | Pathological AD | Astrocyte | Ast.6 | -0.154321 | 1.89E-08 | 0.001434 | 0.04 | -0.50805 | 2.00E-06 | -0.00283 | 0.04 | -0.5068 | 2.00E-06 |
| Micro subacute infarctions regardless of location | CALD1 | Pathological AD | Oligodendrocytes | Oli.10 | -0.011106 | 0.1407259 | 0.000196 | 0.048 | 0.05888 | 2.00E-06 | 0.00332 | 4.80E-02 | 0.0591 | 2.00E-06 |
| Micro subacute infarctions regardless of location | CALD1 | Pathological AD | Inhibitory Neuron | Inh.11 | -0.012564 | 0.5386241 | 0.000906 | 0.024 | -0.03391 | 0.02 | -0.02744 | 4.80E-02 | -0.033 | 0.024 |
| Micro subacute infarctions regardless of location | CALD1 | Pathological AD | Inhibitory Neuron | Inh.16 | -0.006763 | 0.541546 | 0.001155 | 2.00E-06 | -0.04224 | 2.00E-06 | -0.02809 | 2.00E-06 | -0.0411 | 2.00E-06 |
| Micro Infarctions in Brainstem regardless of age | CALD1 | Pathological AD | Macrophages | Macrophag | 0.117447 | 0.5975522 | 2.35E-06 | 2.00E-06 | 0.0195 | 2.00E-06 | 1.05E-05 | NA | 0.2246 | 2.00E-06 |
| Micro Infarctions in Brainstem regardless of age | CALD1 | Pathological AD | Oligodendrocytes | Oli.2 | 0.003272 | 0.7651719 | 0.000647 | 0.032 | 0.13393 | 2.00E-06 | 0.0048 | 3.20E-02 | 0.1348 | 2.00E-06 |
| Micro Infarctions in Brainstem regardless of age | CALD1 | Pathological AD | Inhibitory Neuron | Inh.16 | -0.006763 | 0.541546 | 0.00108 | 0.024 | 0.11017 | 2.00E-06 | 0.00969 | 2.40E-02 | 0.1115 | 2.00E-06 |
| Micro subacute infarctions regardless of age | CALD1 | Pathological AD | Astrocyte | Ast.1 | 0.014155 | 0.0727729 | -0.000107 | 0.036 | 0.03803 | 2.00E-06 | -0.00282 | 3.60E-02 | 0.0379 | 2.00E-06 |
| Micro subacute infarctions regardless of age | CALD1 | Pathological AD | Astrocyte | Ast.5 | -0.041326 | 0.0037072 | 0.000844 | 2.00E-06 | 0.10619 | 2.00E-06 | 0.00788 | 2.00E-06 | 0.1071 | 2.00E-06 |
| Micro subacute infarctions regardless of age | CALD1 | Pathological AD | Endothelial | End.3 | -0.118087 | 0.0009592 | 0.011071 | 2.00E-06 | 0.05787 | 0.092 | 0.15833 | 5.20E-02 | 0.0699 | 0.052 |
| Micro subacute infarctions regardless of age | CALD1 | Pathological AD | Pericytes | Peri.1 | 0.023819 | 0.8834961 | 0.006572 | 0.044 | 0.01652 | 0.672 | 0.28313 | 0.58 | 0.0232 | 0.56 |
| Micro subacute infarctions regardless of age | CALD1 | Pathological AD | Inhibitory Neuron | Inh.15 | 0.012141 | 0.1454146 | 0.001495 | 2.00E-06 | 0.04151 | 2.00E-06 | 0.03472 | 2.00E-06 | 0.0431 | 2.00E-06 |
| Micro subacute infarctions regardless of age | CALD1 | Pathological AD | Inhibitory Neuron | Inh.16 | -0.006763 | 0.541546 | 0.000642 | 0.004 | 0.0511 | 2.00E-06 | 0.01241 | 4.00E-03 | 0.0518 | 2.00E-06 |
| Micro Infarctions in Subcortex regardless of age | CALD1 | Pathological AD | Astrocyte | Ast.1 | 0.014155 | 0.0727729 | -0.00017 | 0.012 | -0.04781 | 2.00E-06 | 0.00355 | 1.20E-02 | -0.048 | 2.00E-06 |
| Micro Infarctions in Subcortex regardless of age | CALD1 | Pathological AD | Astrocyte | Ast.5 | -0.041326 | 0.0037072 | 0.00058 | 2.00E-06 | 0.16459 | 2.00E-06 | 0.00351 | 2.00E-06 | 0.1653 | 2.00E-06 |
| Micro Infarctions in Subcortex regardless of age | CALD1 | Pathological AD | Endothelial | End.1 | -0.07079 | 0.0481156 | 0.003375 | 0.044 | 0.01386 | 0.712 | 0.19529 | 0.644 | 0.0173 | 0.632 |
| Micro Infarctions in Subcortex regardless of age | CALD1 | Pathological AD | Endothelial | End.3 | -0.118087 | 0.0009592 | 0.009381 | 2.00E-06 | 0.03116 | 0.412 | 0.22912 | 0.216 | 0.0409 | 0.216 |
| Micro Infarctions in Subcortex regardless of age | CALD1 | Pathological AD | Oligodendrocytes | Oli.2 | 0.003272 | 0.7651719 | -0.000361 | 0.04 | 0.02236 | 0.004 | -0.01642 | 4.40E-02 | 0.022 | 0.004 |
| Micro Infarctions in Subcortex regardless of age | CALD1 | Pathological AD | Inhibitory Neuron | Inh.11 | -0.012564 | 0.5386241 | 0.000738 | 0.02 | -0.04209 | 2.00E-06 | -0.01783 | 0.02 | -0.0414 | 2.00E-06 |
| Micro Infarctions in Subcortex regardless of age | CALD1 | Pathological AD | Inhibitory Neuron | Inh.16 | -0.006763 | 0.541546 | 0.000518 | 0.028 | -0.00146 | 0.836 | -0.55108 | 0.876 | -0.0009 | 0.88 |
| Acute Infarctions in Cortex regardless of size | CALD1 | Pathological AD | Astrocyte | Ast.1 | 0.014155 | 0.0727729 | 0.000187 | 0.044 | -0.08401 | 2.00E-06 | -0.00223 | 4.40E-02 | -0.0838 | 2.00E-06 |
| Acute Infarctions in Cortex regardless of size | CALD1 | Pathological AD | Astrocyte | Ast.5 | -0.041326 | 0.0037072 | 0.000978 | 2.00E-06 | -0.01909 | 0.072 | -0.05395 | 8.80E-02 | -0.0181 | 0.088 |
| Acute Infarctions in Cortex regardless of size | CALD1 | Pathological AD | Astrocyte | Ast.6 | -0.154321 | 1.89E-08 | 0.004149 | 2.00E-06 | -0.32553 | 2.00E-06 | -0.01286 | 2.00E-06 | -0.3226 | 2.00E-06 |
| Acute Infarctions in Cortex regardless of size | CALD1 | Pathological AD | Astrocyte | Ast.10 | -0.010752 | 0.6156192 | 0.005331 | 2.00E-06 | -0.04799 | 0.168 | -0.12163 | 0.236 | -0.0438 | 0.236 |
| Acute Infarctions in Cortex regardless of size | CALD1 | Pathological AD | Oligodendrocytes | Oli.1 | -0.01883 | 0.3882736 | 0.002648 | 0.004 | -0.08491 | 2.00E-06 | -0.03211 | 4.00E-03 | -0.0825 | 2.00E-06 |
| Acute Infarctions in Cortex regardless of size | CALD1 | Pathological AD | Oligodendrocytes | Oli.4 | 0.095207 | 2.49E-08 | 0.000305 | 0.016 | -0.49166 | 2.00E-06 | -0.00062 | 1.60E-02 | -0.4895 | 2.00E-06 |
| Acute Infarctions in Cortex regardless of size | CALD1 | Pathological AD | Oligodendrocytes | Oli.10 | -0.011106 | 0.1407259 | -0.000414 | 2.00E-06 | -0.11829 | 2.00E-06 | 0.00349 | 2.00E-06 | -0.1187 | 2.00E-06 |
| Acute Infarctions in Cortex regardless of size | CALD1 | Pathological AD | Inhibitory Neuron | Inh.6 | 0.006364 | 0.6438658 | 0.00033 | 0.044 | 0.01143 | 0.312 | 0.02801 | 0.336 | 0.0118 | 0.3 |
| Acute Infarctions in Cortex regardless of size | CALD1 | Pathological AD | Inhibitory Neuron | Inh.10 | 0.006319 | 0.5820218 | 0.000378 | 0.02 | -0.0064 | 0.516 | -0.06267 | 0.556 | -0.006 | 0.536 |
| Acute Infarctions in Cortex regardless of size | CALD1 | Pathological AD | Inhibitory Neuron | Inh.11 | -0.012564 | 0.5386241 | 0.001065 | 0.02 | -0.038 | 0.028 | -0.02882 | 4.80E-02 | -0.037 | 0.028 |
| Acute Infarctions in Cortex regardless of size | CALD1 | Pathological AD | Inhibitory Neuron | Inh.15 | 0.012141 | 0.1454146 | 0.003292 | 2.00E-06 | 0.01419 | 0.172 | 0.18789 | 0.1 | 0.0175 | 0.1 |
| Acute Infarctions in Cortex regardless of size | CALD1 | Pathological AD | Inhibitory Neuron | Inh.16 | -0.006763 | 0.541546 | 0.001614 | 2.00E-06 | -0.02746 | 0.04 | -0.06236 | 4.80E-02 | -0.0259 | 0.048 |
| Acute Infarctions in Subcortex regardless of size | CALD1 | Pathological AD | Astrocyte | Ast.5 | -0.041326 | 0.0037072 | 0.002337 | 2.00E-06 | 0.06525 | 2.00E-06 | 0.03451 | 2.00E-06 | 0.0677 | 2.00E-06 |

| | | | | | | | | | | | | | | |
|---|---|---|---|---|---|---|---|---|---|---|---|---|---|---|
| Acute Infarctions in Subcortex regardless of size | CALD1 | Pathological AD | Macrophages | Macrophag | 0.117447 | 0.5975522 | -4.40E-07 | 2.00E-06 | -0.58701 | 2.00E-06 | 5.50E-07 | NA | -0.7997 | 2.00E-06 |
| Acute Infarctions in Subcortex regardless of size | CALD1 | Pathological AD | Oligodendrocytes | Oli.10 | -0.011106 | 0.1407259 | -0.000389 | 0.008 | -0.09291 | 2.00E-06 | 0.00417 | 8.00E-03 | -0.0933 | 2.00E-06 |
| Acute Infarctions in Subcortex regardless of size | CALD1 | Pathological AD | Inhibitory Neuron | Inh.2 | -0.001096 | 0.9543969 | 0.003081 | 2.00E-06 | -0.11617 | 2.00E-06 | -0.0272 | 2.00E-06 | -0.1133 | 2.00E-06 |
| Acute Infarctions in Subcortex regardless of size | CALD1 | Pathological AD | Inhibitory Neuron | Inh.10 | 0.006319 | 0.5820218 | 0.000599 | 0.016 | -0.09756 | 2.00E-06 | -0.00617 | 1.60E-02 | -0.097 | 2.00E-06 |
| Acute Infarctions in Subcortex regardless of size | CALD1 | Pathological AD | Inhibitory Neuron | Inh.12 | 0.008658 | 0.6149502 | 0.001585 | 0.016 | -0.07299 | 0.004 | -0.02217 | 0.02 | -0.0715 | 0.004 |
| Acute Infarctions in Subcortex regardless of size | CALD1 | Pathological AD | Inhibitory Neuron | Inh.15 | 0.012141 | 0.1454146 | 0.003082 | 2.00E-06 | -0.12185 | 2.00E-06 | -0.02592 | 2.00E-06 | -0.1189 | 2.00E-06 |
| Acute Infarctions regardless of size/location | CALD1 | Pathological AD | Astrocyte | Ast.5 | -0.041326 | 0.0037072 | 0.001753 | 2.00E-06 | -0.01016 | 0.216 | -0.20838 | 0.292 | -0.0084 | 0.292 |
| Acute Infarctions regardless of size/location | CALD1 | Pathological AD | Astrocyte | Ast.6 | -0.154321 | 1.89E-08 | 0.002587 | 2.00E-06 | -0.16071 | 2.00E-06 | -0.0163 | 2.00E-06 | -0.1587 | 2.00E-06 |
| Acute Infarctions regardless of size/location | CALD1 | Pathological AD | Astrocyte | Ast.10 | -0.010752 | 0.6156192 | 0.005222 | 2.00E-06 | -0.04637 | 0.18 | -0.12354 | 0.244 | -0.0423 | 0.244 |
| Acute Infarctions regardless of size/location | CALD1 | Pathological AD | Oligodendrocytes | Oli.1 | -0.01883 | 0.3882736 | 0.001643 | 0.012 | 0.03586 | 0.036 | 0.04372 | 4.40E-02 | 0.0376 | 0.032 |
| Acute Infarctions regardless of size/location | CALD1 | Pathological AD | Oligodendrocytes | Oli.4 | 0.095207 | 2.49E-08 | 0.000362 | 0.016 | -0.48053 | 2.00E-06 | -0.00076 | 1.60E-02 | -0.4785 | 2.00E-06 |
| Acute Infarctions regardless of size/location | CALD1 | Pathological AD | Inhibitory Neuron | Inh.2 | -0.001096 | 0.9543969 | 0.001127 | 0.004 | 0.0124 | 0.316 | 0.08323 | 0.284 | 0.0135 | 0.28 |
| Acute Infarctions regardless of size/location | CALD1 | Pathological AD | Inhibitory Neuron | Inh.10 | 0.006319 | 0.5820218 | 0.000366 | 0.02 | 0.00397 | 0.596 | 0.08426 | 0.552 | 0.0043 | 0.556 |
| Acute Infarctions regardless of size/location | CALD1 | Pathological AD | Inhibitory Neuron | Inh.11 | -0.012564 | 0.5386241 | 0.001085 | 0.02 | -0.02764 | 0.064 | -0.04082 | 9.60E-02 | -0.0266 | 0.076 |
| Acute Infarctions regardless of size/location | CALD1 | Pathological AD | Inhibitory Neuron | Inh.15 | 0.012141 | 0.1454146 | 0.002726 | 2.00E-06 | 0.00041 | 0.952 | 0.86939 | 0.72 | 0.0031 | 0.72 |
| Acute Infarctions regardless of size/location | CALD1 | Pathological AD | Inhibitory Neuron | Inh.16 | -0.006763 | 0.541546 | 0.001178 | 2.00E-06 | -0.04195 | 2.00E-06 | -0.02887 | 2.00E-06 | -0.0408 | 2.00E-06 |
| Chronic Infarctions in Brainstem regardless of size | CALD1 | Pathological AD | Oligodendrocytes | Oli.2 | 0.003272 | 0.7651719 | 0.000688 | 0.036 | -0.08423 | 2.00E-06 | -0.00823 | 3.60E-02 | -0.0836 | 2.00E-06 |
| Chronic Infarctions in Brainstem regardless of size | CALD1 | Pathological AD | Oligodendrocytes | Oli.5 | -0.021933 | 0.5780774 | 0.005375 | 0.024 | -0.08804 | 0.02 | -0.06478 | 5.60E-02 | -0.083 | 0.032 |
| Chronic Infarctions in Brainstem regardless of size | CALD1 | Pathological AD | Oligodendrocytes | Oli.10 | -0.011106 | 0.1407259 | 0.000247 | 0.036 | 0.03879 | 2.00E-06 | 0.00632 | 3.60E-02 | 0.039 | 2.00E-06 |
| Chronic Infarctions in Cortex regardless of size | CALD1 | Pathological AD | Astrocyte | Ast.1 | 0.014155 | 0.0727729 | 0.000101 | 0.032 | 0.08873 | 2.00E-06 | 0.00114 | 3.20E-02 | 0.0888 | 2.00E-06 |
| Chronic Infarctions in Cortex regardless of size | CALD1 | Pathological AD | Endothelial | End.1 | -0.07079 | 0.0481156 | 0.004056 | 0.012 | 0.08259 | 0.004 | 0.04657 | 1.60E-02 | 0.0871 | 0.004 |
| Chronic Infarctions in Cortex regardless of size | CALD1 | Pathological AD | Endothelial | End.3 | -0.118087 | 0.0009592 | 0.012716 | 2.00E-06 | 0.05763 | 0.052 | 0.17802 | 2.40E-02 | 0.0714 | 0.024 |
| Chronic Infarctions in Cortex regardless of size | CALD1 | Pathological AD | Oligodendrocytes | Oli.12 | 0.031559 | 0.0044031 | 0.000212 | 0.024 | 0.03989 | 2.00E-06 | 0.00529 | 2.40E-02 | 0.0401 | 2.00E-06 |
| Chronic Infarctions in Cortex regardless of size | CALD1 | Pathological AD | Oligodendrocytes | Oli.13 | 0.067172 | 5.56E-06 | 0.000453 | 0.016 | -0.05357 | 2.00E-06 | -0.00852 | 1.60E-02 | -0.0532 | 2.00E-06 |
| Chronic Infarctions in Cortex regardless of size | CALD1 | Pathological AD | Inhibitory Neuron | Inh.15 | 0.012141 | 0.1454146 | 0.001035 | 2.00E-06 | 0.05097 | 2.00E-06 | 0.01988 | 2.00E-06 | 0.0521 | 2.00E-06 |
| Chronic Infarctions in Cortex regardless of size | CALD1 | Pathological AD | Inhibitory Neuron | Inh.16 | -0.006763 | 0.541546 | 0.000559 | 0.012 | 0.06695 | 2.00E-06 | 0.00828 | 1.20E-02 | 0.0676 | 2.00E-06 |
| Chronic Infarctions in Subcortex regardless of size | CALD1 | Pathological AD | Endothelial | End.1 | -0.07079 | 0.0481156 | 0.003826 | 0.036 | 0.10031 | 2.00E-06 | 0.03658 | 3.60E-02 | 0.1046 | 2.00E-06 |
| Chronic Infarctions in Subcortex regardless of size | CALD1 | Pathological AD | Endothelial | End.3 | -0.118087 | 0.0009592 | 0.010344 | 2.00E-06 | 0.10701 | 2.00E-06 | 0.0869 | 2.00E-06 | 0.119 | 2.00E-06 |
| Chronic Infarctions in Subcortex regardless of size | CALD1 | Pathological AD | Oligodendrocytes | Oli.12 | 0.031559 | 0.0044031 | 0.000204 | 0.02 | 0.07872 | 2.00E-06 | 0.00259 | 0.02 | 0.0789 | 2.00E-06 |
| Chronic Infarctions in Subcortex regardless of size | CALD1 | Pathological AD | Inhibitory Neuron | Inh.15 | 0.012141 | 0.1454146 | -0.000717 | 0.032 | 0.05576 | 2.00E-06 | -0.01303 | 3.20E-02 | 0.055 | 2.00E-06 |
| Chronic infarctions regardless of size/location | CALD1 | Pathological AD | Astrocyte | Ast.6 | -0.154321 | 1.89E-08 | -0.000643 | 0.04 | 0.07376 | 2.00E-06 | -0.00881 | 0.04 | 0.073 | 2.00E-06 |
| Chronic infarctions regardless of size/location | CALD1 | Pathological AD | Endothelial | End.1 | -0.07079 | 0.0481156 | 0.00285 | 0.044 | 0.14752 | 2.00E-06 | 0.01889 | 4.40E-02 | 0.1509 | 2.00E-06 |
| Chronic infarctions regardless of size/location | CALD1 | Pathological AD | Endothelial | End.3 | -0.118087 | 0.0009592 | 0.009977 | 2.00E-06 | 0.12923 | 2.00E-06 | 0.07076 | 2.00E-06 | 0.141 | 2.00E-06 |
| Chronic infarctions regardless of size/location | CALD1 | Pathological AD | Pericytes | Peri.1 | 0.023819 | 0.8834961 | 0.004881 | 0.044 | 0.05203 | 0.132 | 0.08537 | 0.136 | 0.0572 | 0.092 |

| | | | | | | | | | | | | | | |
|---|---|---|---|---|---|---|---|---|---|---|---|---|---|---|
| Chronic infarctions regardless of size/location | CALD1 | Pathological AD | Oligodendrocytes | Oli.10 | -0.011106 | 0.1407259 | 0.000178 | 2.00E-06 | 0.12342 | 2.00E-06 | 0.00144 | 2.00E-06 | 0.1236 | 2.00E-06 |
| Chronic infarctions regardless of size/location | CALD1 | Pathological AD | Oligodendrocytes | Oli.12 | 0.031559 | 0.0044031 | 0.000274 | 0.016 | 0.07159 | 2.00E-06 | 0.00381 | 1.60E-02 | 0.0719 | 2.00E-06 |
| Chronic infarctions regardless of size/location | CALD1 | Pathological AD | Inhibitory Neuron | Inh.14 | -0.193466 | 0.0032097 | -0.004009 | 0.008 | -0.0116 | 0.56 | 0.25879 | 0.44 | -0.0155 | 0.432 |
| Chronic infarctions regardless of size/location | CALD1 | Pathological AD | Inhibitory Neuron | Inh.15 | 0.012141 | 0.1454146 | -0.0006 | 0.04 | 0.07099 | 2.00E-06 | -0.00853 | 0.04 | 0.0703 | 2.00E-06 |
| Subacute Infarctions in Brainstem regardless of si | CALD1 | Pathological AD | Astrocyte | Ast.1 | 0.014155 | 0.0727729 | -0.000372 | 0.008 | 0.14401 | 2.00E-06 | -0.00259 | 8.00E-03 | 0.1436 | 2.00E-06 |
| Subacute Infarctions in Brainstem regardless of si | CALD1 | Pathological AD | Oligodendrocytes | Oli.10 | -0.011106 | 0.1407259 | -0.000695 | 2.00E-06 | -0.01602 | 0.14 | 0.04163 | 0.136 | -0.0167 | 0.136 |
| Subacute Infarctions in Brainstem regardless of si | CALD1 | Pathological AD | Inhibitory Neuron | Inh.15 | 0.012141 | 0.1454146 | 0.002747 | 0.004 | 0.07173 | 2.00E-06 | 0.03677 | 4.00E-03 | 0.0747 | 2.00E-06 |
| Subacute Infarctions in Brainstem regardless of si | CALD1 | Pathological AD | Inhibitory Neuron | Inh.16 | -0.006763 | 0.541546 | 0.001593 | 0.032 | -0.09197 | 2.00E-06 | -0.01761 | 3.20E-02 | -0.0905 | 2.00E-06 |
| Subacute Infarctions in Cortex regardless of size | CALD1 | Pathological AD | Astrocyte | Ast.1 | 0.014155 | 0.0727729 | -0.000185 | 0.02 | -0.07046 | 2.00E-06 | 0.00262 | 0.02 | -0.0706 | 2.00E-06 |
| Subacute Infarctions in Cortex regardless of size | CALD1 | Pathological AD | Astrocyte | Ast.5 | -0.041326 | 0.0037072 | 0.001635 | 2.00E-06 | 0.06939 | 2.00E-06 | 0.02299 | 2.00E-06 | 0.0711 | 2.00E-06 |
| Subacute Infarctions in Cortex regardless of size | CALD1 | Pathological AD | Astrocyte | Ast.10 | -0.010752 | 0.6156192 | 0.001607 | 0.004 | 0.06736 | 2.00E-06 | 0.02286 | 4.00E-03 | 0.0703 | 2.00E-06 |
| Subacute Infarctions in Cortex regardless of size | CALD1 | Pathological AD | Macrophages | Macrophag | 0.117447 | 0.5975522 | -0.004729 | 0.044 | -0.04585 | 0.408 | 0.09377 | 0.384 | -0.0504 | 0.364 |
| Subacute Infarctions in Cortex regardless of size | CALD1 | Pathological AD | Inhibitory Neuron | Inh.10 | 0.006319 | 0.5820218 | 0.00023 | 0.048 | 0.03887 | 2.00E-06 | 0.00589 | 4.80E-02 | 0.0391 | 2.00E-06 |
| Subacute Infarctions in Cortex regardless of size | CALD1 | Pathological AD | Inhibitory Neuron | Inh.11 | -0.012564 | 0.5386241 | 0.000851 | 0.036 | 0.00538 | 0.792 | 0.13636 | 0.768 | 0.0062 | 0.756 |
| Subacute Infarctions in Cortex regardless of size | CALD1 | Pathological AD | Inhibitory Neuron | Inh.15 | 0.012141 | 0.1454146 | 0.003066 | 2.00E-06 | 0.0242 | 0.032 | 0.11217 | 8.00E-03 | 0.0273 | 0.008 |
| Subacute Infarctions in Cortex regardless of size | CALD1 | Pathological AD | Inhibitory Neuron | Inh.16 | -0.006763 | 0.541546 | 0.001183 | 2.00E-06 | 0.02299 | 0.076 | 0.04889 | 6.40E-02 | 0.0242 | 0.064 |
| Subacute Infarctions in Subcortex regardless of si | CALD1 | Pathological AD | Astrocyte | Ast.1 | 0.014155 | 0.0727729 | -0.000243 | 0.012 | -0.04434 | 2.00E-06 | 0.00544 | 1.20E-02 | -0.0446 | 2.00E-06 |
| Subacute Infarctions in Subcortex regardless of si | CALD1 | Pathological AD | Astrocyte | Ast.5 | -0.041326 | 0.0037072 | 0.000568 | 2.00E-06 | 0.08563 | 2.00E-06 | 0.00659 | 2.00E-06 | 0.0862 | 2.00E-06 |
| Subacute Infarctions in Subcortex regardless of si | CALD1 | Pathological AD | Oligodendrocytes | Oli.2 | 0.003272 | 0.7651719 | 0.000526 | 0.012 | -0.04902 | 2.00E-06 | -0.01084 | 1.20E-02 | -0.0485 | 2.00E-06 |
| Subacute Infarctions in Subcortex regardless of si | CALD1 | Pathological AD | Oligodendrocytes | Oli.12 | 0.031559 | 0.0044031 | 0.000303 | 0.028 | -0.06668 | 2.00E-06 | -0.00456 | 2.80E-02 | -0.0664 | 2.00E-06 |
| Subacute Infarctions in Subcortex regardless of si | CALD1 | Pathological AD | Inhibitory Neuron | Inh.16 | -0.006763 | 0.541546 | 0.000783 | 0.012 | -0.05276 | 2.00E-06 | -0.01506 | 1.20E-02 | -0.052 | 2.00E-06 |
| Subacute Infarctions regardless of size/location | CALD1 | Pathological AD | Astrocyte | Ast.1 | 0.014155 | 0.0727729 | -0.00017 | 0.008 | 0.02464 | 2.00E-06 | -0.00695 | 8.00E-03 | 0.0245 | 2.00E-06 |
| Subacute Infarctions regardless of size/location | CALD1 | Pathological AD | Astrocyte | Ast.5 | -0.041326 | 0.0037072 | 0.00085 | 2.00E-06 | 0.12367 | 2.00E-06 | 0.00682 | 2.00E-06 | 0.1246 | 2.00E-06 |
| Subacute Infarctions regardless of size/location | CALD1 | Pathological AD | Oligodendrocytes | Oli.10 | -0.011106 | 0.1407259 | -0.000169 | 0.02 | 0.02258 | 2.00E-06 | -0.00754 | 0.02 | 0.0224 | 2.00E-06 |
| Subacute Infarctions regardless of size/location | CALD1 | Pathological AD | Inhibitory Neuron | Inh.11 | -0.012564 | 0.5386241 | 0.000659 | 0.024 | 0.02534 | 0.028 | 0.02533 | 0.04 | 0.026 | 0.016 |
| Subacute Infarctions regardless of size/location | CALD1 | Pathological AD | Inhibitory Neuron | Inh.15 | 0.012141 | 0.1454146 | 0.001091 | 0.016 | 0.00233 | 0.852 | 0.31876 | 0.756 | 0.0034 | 0.74 |
| Subacute Infarctions regardless of size/location | CALD1 | Pathological AD | Inhibitory Neuron | Inh.16 | -0.006763 | 0.541546 | 0.000873 | 2.00E-06 | -0.00347 | 0.752 | -0.33572 | 0.844 | -0.0026 | 0.844 |
| Infarctions in Brainstem regardless of size/age | CALD1 | Pathological AD | Astrocyte | Ast.1 | 0.014155 | 0.0727729 | -0.000241 | 0.008 | 0.00613 | 0.364 | -0.04086 | 0.392 | 0.0059 | 0.384 |
| Infarctions in Cortex regardless of size/age | CALD1 | Pathological AD | Astrocyte | Ast.1 | 0.014155 | 0.0727729 | 8.49E-05 | 0.036 | 0.08201 | 2.00E-06 | 0.00103 | 3.60E-02 | 0.0821 | 2.00E-06 |
| Infarctions in Cortex regardless of size/age | CALD1 | Pathological AD | Astrocyte | Ast.6 | -0.154321 | 1.89E-08 | 0.000799 | 0.036 | -0.12244 | 2.00E-06 | -0.00656 | 3.60E-02 | -0.1218 | 2.00E-06 |
| Infarctions in Cortex regardless of size/age | CALD1 | Pathological AD | Endothelial | End.3 | -0.118087 | 0.0009592 | 0.01088 | 2.00E-06 | 0.04914 | 0.136 | 0.17907 | 6.80E-02 | 0.0608 | 0.068 |
| Infarctions in Cortex regardless of size/age | CALD1 | Pathological AD | Pericytes | Peri.1 | 0.023819 | 0.8834961 | 0.006002 | 0.048 | 0.04398 | 0.256 | 0.11939 | 0.248 | 0.0503 | 0.208 |
| Infarctions in Cortex regardless of size/age | CALD1 | Pathological AD | Oligodendrocytes | Oli.10 | -0.011106 | 0.1407259 | -0.000135 | 0.028 | 0.09321 | 2.00E-06 | -0.00145 | 2.80E-02 | 0.0931 | 2.00E-06 |
| Infarctions in Cortex regardless of size/age | CALD1 | Pathological AD | Inhibitory Neuron | Inh.14 | -0.193466 | 0.0032097 | -0.002827 | 0.048 | -0.23392 | 2.00E-06 | 0.012 | 4.80E-02 | -0.2355 | 2.00E-06 |

| | | | | | | | | | | | | | | |
|---|---|---|---|---|---|---|---|---|---|---|---|---|---|---|
| Infarctions in Cortex regardless of size/age | CALD1 | Pathological AD | Inhibitory Neuron | Inh.15 | 0.012141 | 0.1454146 | 0.002145 | 2.00E-06 | 0.06755 | 2.00E-06 | 0.03071 | 2.00E-06 | 0.0698 | 2.00E-06 |
| Infarctions in Cortex regardless of size/age | CALD1 | Pathological AD | Inhibitory Neuron | Inh.16 | -0.006763 | 0.541546 | 0.000787 | 2.00E-06 | 0.07283 | 2.00E-06 | 0.01069 | 2.00E-06 | 0.0737 | 2.00E-06 |
| Infarctions in Subcortex regardless of size/age | CALD1 | Pathological AD | Astrocyte | Ast.5 | -0.041326 | 0.0037072 | 0.000494 | 2.00E-06 | 0.09775 | 2.00E-06 | 0.00503 | 2.00E-06 | 0.0983 | 2.00E-06 |
| Infarctions in Subcortex regardless of size/age | CALD1 | Pathological AD | Endothelial | End.1 | -0.07079 | 0.0481156 | 0.002961 | 0.048 | 0.0701 | 2.00E-06 | 0.0404 | 4.80E-02 | 0.0733 | 2.00E-06 |
| Infarctions in Subcortex regardless of size/age | CALD1 | Pathological AD | Endothelial | End.3 | -0.118087 | 0.0009592 | 0.008937 | 2.00E-06 | 0.06557 | 0.016 | 0.11872 | 4.00E-03 | 0.0753 | 0.004 |
| Infarctions in Subcortex regardless of size/age | CALD1 | Pathological AD | Oligodendrocytes | Oli.12 | 0.031559 | 0.0044031 | 0.000238 | 0.008 | 0.01352 | 0.008 | 0.01733 | 1.60E-02 | 0.0138 | 0.008 |
| Infarctions in Subcortex regardless of size/age | CALD1 | Pathological AD | Inhibitory Neuron | Inh.14 | -0.193466 | 0.0032097 | -0.003574 | 0.008 | 0.03799 | 0.072 | -0.10497 | 0.108 | 0.0341 | 0.1 |
| Gross Acute Infarctions in Cortex | CALD1 | Amyloid | Astrocyte | Ast.1 | 0.014155 | 0.0727729 | 0.006029 | 0.004 | -0.2258 | 2.00E-06 | -0.02743 | 4.00E-03 | -0.2198 | 2.00E-06 |
| Gross Acute Infarctions in Cortex | CALD1 | Amyloid | Astrocyte | Ast.5 | -0.041326 | 0.0037072 | -0.005375 | 0.008 | 1.46351 | 2.00E-06 | -0.00369 | 8.00E-03 | 1.4581 | 2.00E-06 |
| Gross Acute Infarctions in Cortex | CALD1 | Amyloid | Astrocyte | Ast.10 | -0.010752 | 0.6156192 | 0.041221 | 0.008 | -2.40895 | 2.00E-06 | -0.01741 | 8.00E-03 | -2.3677 | 2.00E-06 |
| Gross Acute Infarctions in Cortex | CALD1 | Amyloid | Oligodendrocytes | Oli.10 | -0.011106 | 0.1407259 | -0.00294 | 2.00E-06 | -1.15032 | 2.00E-06 | 0.00255 | 2.00E-06 | -1.1533 | 2.00E-06 |
| Gross Acute Infarctions in Cortex | CALD1 | Amyloid | Oligodendrocytes | Oli.11 | 0.007422 | 0.3621023 | 0.003112 | 0.004 | -0.62968 | 2.00E-06 | -0.00497 | 4.00E-03 | -0.6266 | 2.00E-06 |
| Gross Acute Infarctions in Cortex | CALD1 | Amyloid | Inhibitory Neuron | Inh.2 | -0.001096 | 0.9543969 | 0.011813 | 0.012 | -0.48583 | 2.00E-06 | -0.02492 | 1.20E-02 | -0.474 | 2.00E-06 |
| Gross Acute Infarctions in Cortex | CALD1 | Amyloid | Inhibitory Neuron | Inh.6 | 0.006364 | 0.6438658 | 0.004232 | 2.00E-06 | -0.86702 | 2.00E-06 | -0.00491 | 2.00E-06 | -0.8628 | 2.00E-06 |
| Gross Acute Infarctions in Cortex | CALD1 | Amyloid | Inhibitory Neuron | Inh.15 | 0.012141 | 0.1454146 | 0.043352 | 2.00E-06 | -0.64979 | 2.00E-06 | -0.07149 | 2.00E-06 | -0.6064 | 2.00E-06 |
| Gross Acute Infarctions in Cortex | CALD1 | Amyloid | Inhibitory Neuron | Inh.16 | -0.006763 | 0.541546 | 0.014841 | 2.00E-06 | -0.80425 | 2.00E-06 | -0.0188 | 2.00E-06 | -0.7894 | 2.00E-06 |
| Gross Acute Infarctions in Cortex | CALD1 | Tau | Astrocyte | Ast.5 | -0.041326 | 0.0037072 | -0.007012 | 0.016 | 4.12889 | 2.00E-06 | -0.0017 | 1.60E-02 | 4.1219 | 2.00E-06 |
| Gross Acute Infarctions in Cortex | CALD1 | Tau | Astrocyte | Ast.10 | -0.010752 | 0.6156192 | -0.0992 | 0.036 | -7.60501 | 2.00E-06 | 0.01288 | 3.60E-02 | -7.7042 | 2.00E-06 |
| Gross Acute Infarctions in Cortex | CALD1 | Tau | Oligodendrocytes | Oli.10 | -0.011106 | 0.1407259 | -0.008662 | 2.00E-06 | -1.1321 | 2.00E-06 | 0.00759 | 2.00E-06 | -1.1408 | 2.00E-06 |
| Gross Acute Infarctions in Cortex | CALD1 | Tau | Oligodendrocytes | Oli.11 | 0.007422 | 0.3621023 | -0.004732 | 0.008 | -1.67234 | 2.00E-06 | 0.00282 | 8.00E-03 | -1.6771 | 2.00E-06 |
| Gross Acute Infarctions in Cortex | CALD1 | Tau | Inhibitory Neuron | Inh.2 | -0.001096 | 0.9543969 | 0.023862 | 0.012 | -1.2005 | 2.00E-06 | -0.02028 | 1.20E-02 | -1.1766 | 2.00E-06 |
| Gross Acute Infarctions in Cortex | CALD1 | Tau | Inhibitory Neuron | Inh.15 | 0.012141 | 0.1454146 | 0.042694 | 2.00E-06 | -1.33403 | 2.00E-06 | -0.03306 | 2.00E-06 | -1.2913 | 2.00E-06 |
| Gross Acute Infarctions in Cortex | CALD1 | Tau | Inhibitory Neuron | Inh.16 | -0.006763 | 0.541546 | 0.015851 | 0.004 | -2.13417 | 2.00E-06 | -0.00748 | 4.00E-03 | -2.1183 | 2.00E-06 |
| Gross Acute Infarctions any location | CALD1 | Amyloid | Astrocyte | Ast.1 | 0.014155 | 0.0727729 | 0.004282 | 0.008 | -0.16152 | 0.02 | -0.02723 | 3.20E-02 | -0.1572 | 0.024 |
| Gross Acute Infarctions any location | CALD1 | Amyloid | Astrocyte | Ast.10 | -0.010752 | 0.6156192 | 0.041221 | 0.008 | -2.40895 | 2.00E-06 | -0.01741 | 8.00E-03 | -2.3677 | 2.00E-06 |
| Gross Acute Infarctions any location | CALD1 | Amyloid | Oligodendrocytes | Oli.10 | -0.011106 | 0.1407259 | -0.002457 | 0.004 | -1.01431 | 2.00E-06 | 0.00242 | 4.00E-03 | -1.0168 | 2.00E-06 |
| Gross Acute Infarctions any location | CALD1 | Amyloid | Oligodendrocytes | Oli.11 | 0.007422 | 0.3621023 | 0.003318 | 2.00E-06 | -0.85509 | 2.00E-06 | -0.0039 | 2.00E-06 | -0.8518 | 2.00E-06 |
| Gross Acute Infarctions any location | CALD1 | Amyloid | Inhibitory Neuron | Inh.2 | -0.001096 | 0.9543969 | 0.015632 | 2.00E-06 | -0.42071 | 2.00E-06 | -0.03859 | 2.00E-06 | -0.4051 | 2.00E-06 |
| Gross Acute Infarctions any location | CALD1 | Amyloid | Inhibitory Neuron | Inh.6 | 0.006364 | 0.6438658 | 0.003515 | 2.00E-06 | -0.81436 | 2.00E-06 | -0.00433 | 2.00E-06 | -0.8108 | 2.00E-06 |
| Gross Acute Infarctions any location | CALD1 | Amyloid | Inhibitory Neuron | Inh.12 | 0.008658 | 0.6149502 | 0.012195 | 0.016 | -0.85559 | 2.00E-06 | -0.01446 | 1.60E-02 | -0.8434 | 2.00E-06 |
| Gross Acute Infarctions any location | CALD1 | Amyloid | Inhibitory Neuron | Inh.15 | 0.012141 | 0.1454146 | 0.040095 | 2.00E-06 | -0.57914 | 2.00E-06 | -0.07438 | 2.00E-06 | -0.539 | 2.00E-06 |
| Gross Acute Infarctions any location | CALD1 | Amyloid | Inhibitory Neuron | Inh.16 | -0.006763 | 0.541546 | 0.015612 | 2.00E-06 | -0.72213 | 2.00E-06 | -0.0221 | 2.00E-06 | -0.7065 | 2.00E-06 |
| Gross Acute Infarctions any location | CALD1 | Tau | Astrocyte | Ast.10 | -0.010752 | 0.6156192 | -0.0992 | 0.036 | -7.60501 | 2.00E-06 | 0.01288 | 3.60E-02 | -7.7042 | 2.00E-06 |
| Gross Acute Infarctions any location | CALD1 | Tau | Oligodendrocytes | Oli.10 | -0.011106 | 0.1407259 | -0.007151 | 0.004 | -1.39086 | 2.00E-06 | 0.00512 | 4.00E-03 | -1.398 | 2.00E-06 |

| | | | | | | | | | | | | | | |
|---|---|---|---|---|---|---|---|---|---|---|---|---|---|---|
| Gross Acute Infarctions any location | CALD1 | Tau | Oligodendrocytes | Oli.11 | 0.007422 | 0.3621023 | -0.004839 | 0.012 | -1.70566 | 2.00E-06 | 0.00283 | 1.20E-02 | -1.7105 | 2.00E-06 |
| Gross Acute Infarctions any location | CALD1 | Tau | Inhibitory Neuron | Inh.2 | -0.001096 | 0.9543969 | 0.031905 | 2.00E-06 | -1.4236 | 2.00E-06 | -0.02293 | 2.00E-06 | -1.3917 | 2.00E-06 |
| Gross Acute Infarctions any location | CALD1 | Tau | Inhibitory Neuron | Inh.12 | 0.008658 | 0.6149502 | 0.025762 | 0.016 | -1.80379 | 2.00E-06 | -0.01449 | 1.60E-02 | -1.778 | 2.00E-06 |
| Gross Acute Infarctions any location | CALD1 | Tau | Inhibitory Neuron | Inh.15 | 0.012141 | 0.1454146 | 0.039666 | 2.00E-06 | -1.40015 | 2.00E-06 | -0.02916 | 2.00E-06 | -1.3605 | 2.00E-06 |
| Gross Acute Infarctions any location | CALD1 | Tau | Inhibitory Neuron | Inh.16 | -0.006763 | 0.541546 | 0.01698 | 0.004 | -2.23127 | 2.00E-06 | -0.00767 | 4.00E-03 | -2.2143 | 2.00E-06 |
| Gross Chronic Infarctions in Brainstem | CALD1 | Amyloid | Astrocyte | Ast.1 | 0.014155 | 0.0727729 | -0.00464 | 0.02 | 0.66864 | 2.00E-06 | -0.00699 | 0.02 | 0.664 | 2.00E-06 |
| Gross Chronic Infarctions in Brainstem | CALD1 | Amyloid | Oligodendrocytes | Oli.2 | 0.003272 | 0.7651719 | 0.009039 | 0.04 | -0.56502 | 2.00E-06 | -0.01626 | 0.04 | -0.556 | 2.00E-06 |
| Gross Chronic Infarctions in Brainstem | CALD1 | Amyloid | Oligodendrocytes | Oli.11 | 0.007422 | 0.3621023 | -0.003521 | 0.008 | -0.85532 | 2.00E-06 | 0.0041 | 8.00E-03 | -0.8588 | 2.00E-06 |
| Gross Chronic Infarctions in Brainstem | CALD1 | Amyloid | Inhibitory Neuron | Inh.15 | 0.012141 | 0.1454146 | 0.021053 | 0.016 | 0.24868 | 0.096 | 0.07805 | 8.80E-02 | 0.2697 | 0.072 |
| Gross Chronic Infarctions in Brainstem | CALD1 | Tau | Microglia | Mic.10 | 0.056047 | 0.1039928 | -0.052948 | 0.032 | -1.8593 | 2.00E-06 | 0.02769 | 3.20E-02 | -1.9122 | 2.00E-06 |
| Gross Chronic Infarctions in Brainstem | CALD1 | Tau | Oligodendrocytes | Oli.2 | 0.003272 | 0.7651719 | 0.009516 | 0.04 | 1.67833 | 2.00E-06 | 0.00564 | 0.04 | 1.6878 | 2.00E-06 |
| Gross Chronic Infarctions in Brainstem | CALD1 | Tau | Oligodendrocytes | Oli.11 | 0.007422 | 0.3621023 | 0.005269 | 0.028 | 2.84377 | 2.00E-06 | 0.00185 | 2.80E-02 | 2.849 | 2.00E-06 |
| Gross Chronic Infarctions in Brainstem | CALD1 | Tau | Inhibitory Neuron | Inh.15 | 0.012141 | 0.1454146 | 0.020702 | 0.016 | -1.658 | 2.00E-06 | -0.01264 | 1.60E-02 | -1.6373 | 2.00E-06 |
| Gross chronic infarctions in cortex | CALD1 | Amyloid | Astrocyte | Ast.1 | 0.014155 | 0.0727729 | 0.003573 | 0.004 | -0.42459 | 2.00E-06 | -0.00849 | 4.00E-03 | -0.421 | 2.00E-06 |
| Gross chronic infarctions in cortex | CALD1 | Amyloid | Endothelial | End.3 | -0.118087 | 0.0009592 | 0.116776 | 0.004 | 1.89461 | 2.00E-06 | 0.05806 | 4.00E-03 | 2.0114 | 2.00E-06 |
| Gross chronic infarctions in cortex | CALD1 | Amyloid | Oligodendrocytes | Oli.11 | 0.007422 | 0.3621023 | 0.001706 | 2.00E-06 | -0.07397 | 0.104 | -0.02362 | 0.112 | -0.0723 | 0.112 |
| Gross chronic infarctions in cortex | CALD1 | Amyloid | Oligodendrocytes | Oli.12 | 0.031559 | 0.0044031 | 0.004944 | 2.00E-06 | 0.47061 | 2.00E-06 | 0.0104 | 2.00E-06 | 0.4756 | 2.00E-06 |
| Gross chronic infarctions in cortex | CALD1 | Amyloid | Oligodendrocytes | Oli.13 | 0.067172 | 5.56E-06 | 0.009094 | 0.012 | -0.16021 | 0.06 | -0.06018 | 9.60E-02 | -0.1511 | 0.084 |
| Gross chronic infarctions in cortex | CALD1 | Amyloid | Inhibitory Neuron | Inh.15 | 0.012141 | 0.1454146 | 0.012286 | 2.00E-06 | 0.21445 | 2.00E-06 | 0.05419 | 2.00E-06 | 0.2267 | 2.00E-06 |
| Gross chronic infarctions in cortex | CALD1 | Tau | Microglia | Mic.16 | 0.035175 | 0.5150294 | 0.084277 | 0.032 | -1.45965 | 2.00E-06 | -0.06128 | 3.20E-02 | -1.3754 | 2.00E-06 |
| Gross chronic infarctions in cortex | CALD1 | Tau | Oligodendrocytes | Oli.11 | 0.007422 | 0.3621023 | -0.00275 | 2.00E-06 | -0.07837 | 0.2 | 0.0339 | 0.184 | -0.0811 | 0.184 |
| Gross chronic infarctions in cortex | CALD1 | Tau | Oligodendrocytes | Oli.12 | 0.031559 | 0.0044031 | 0.004817 | 0.036 | 0.57024 | 2.00E-06 | 0.00838 | 3.60E-02 | 0.5751 | 2.00E-06 |
| Gross chronic infarctions in cortex | CALD1 | Tau | Oligodendrocytes | Oli.13 | 0.067172 | 5.56E-06 | 0.020813 | 0.02 | -0.34736 | 0.044 | -0.06374 | 7.60E-02 | -0.3265 | 0.056 |
| Gross chronic infarctions in cortex | CALD1 | Tau | Inhibitory Neuron | Inh.15 | 0.012141 | 0.1454146 | 0.011662 | 2.00E-06 | 1.17383 | 2.00E-06 | 0.00984 | 2.00E-06 | 1.1855 | 2.00E-06 |
| Gross chronic infarctions in subcortex | CALD1 | Amyloid | Astrocyte | Ast.5 | -0.041326 | 0.0037072 | -0.003683 | 2.00E-06 | 1.17533 | 2.00E-06 | -0.00314 | 2.00E-06 | 1.1716 | 2.00E-06 |
| Gross chronic infarctions in subcortex | CALD1 | Amyloid | Endothelial | End.3 | -0.118087 | 0.0009592 | 0.089423 | 0.004 | 1.64353 | 2.00E-06 | 0.0516 | 4.00E-03 | 1.733 | 2.00E-06 |
| Gross chronic infarctions in subcortex | CALD1 | Amyloid | Oligodendrocytes | Oli.11 | 0.007422 | 0.3621023 | -0.001864 | 0.008 | -0.18678 | 2.00E-06 | 0.00988 | 8.00E-03 | -0.1886 | 2.00E-06 |
| Gross chronic infarctions in subcortex | CALD1 | Amyloid | Oligodendrocytes | Oli.12 | 0.031559 | 0.0044031 | 0.002632 | 0.016 | 0.26066 | 2.00E-06 | 0.01 | 1.60E-02 | 0.2633 | 2.00E-06 |
| Gross chronic infarctions in subcortex | CALD1 | Amyloid | Oligodendrocytes | Oli.13 | 0.067172 | 5.56E-06 | 0.007004 | 0.04 | 0.79342 | 2.00E-06 | 0.00875 | 0.04 | 0.8004 | 2.00E-06 |
| Gross chronic infarctions in subcortex | CALD1 | Amyloid | Inhibitory Neuron | Inh.12 | 0.008658 | 0.6149502 | -0.005116 | 0.044 | 0.31226 | 2.00E-06 | -0.01666 | 4.40E-02 | 0.3071 | 2.00E-06 |
| Gross chronic infarctions in subcortex | CALD1 | Amyloid | Inhibitory Neuron | Inh.14 | -0.193466 | 0.0032097 | -0.033898 | 0.044 | 1.15929 | 2.00E-06 | -0.03012 | 4.40E-02 | 1.1254 | 2.00E-06 |
| Gross chronic infarctions in subcortex | CALD1 | Amyloid | Inhibitory Neuron | Inh.15 | 0.012141 | 0.1454146 | -0.01021 | 0.004 | 0.24588 | 2.00E-06 | -0.04332 | 4.00E-03 | 0.2357 | 2.00E-06 |
| Gross chronic infarctions in subcortex | CALD1 | Tau | Astrocyte | Ast.5 | -0.041326 | 0.0037072 | -0.004492 | 0.008 | 1.88944 | 2.00E-06 | -0.00238 | 8.00E-03 | 1.8849 | 2.00E-06 |
| Gross chronic infarctions in subcortex | CALD1 | Tau | Oligodendrocytes | Oli.11 | 0.007422 | 0.3621023 | 0.002794 | 0.016 | 0.92883 | 2.00E-06 | 0.003 | 1.60E-02 | 0.9316 | 2.00E-06 |

| | | | | | | | | | | | | | | |
|---|---|---|---|---|---|---|---|---|---|---|---|---|---|---|
| Gross chronic infarctions in subcortex | CALD1 | Tau | Oligodendrocytes | Oli.12 | 0.031559 | 0.0044031 | 0.002362 | 0.048 | 1.39276 | 2.00E-06 | 0.00169 | 4.80E-02 | 1.3951 | 2.00E-06 |
| Gross chronic infarctions in subcortex | CALD1 | Tau | Inhibitory Neuron | Inh.12 | 0.008658 | 0.6149502 | -0.011052 | 0.044 | 1.31526 | 2.00E-06 | -0.00847 | 4.40E-02 | 1.3042 | 2.00E-06 |
| Gross chronic infarctions in subcortex | CALD1 | Tau | Inhibitory Neuron | Inh.14 | -0.193466 | 0.0032097 | -0.043737 | 0.02 | 9.22479 | 2.00E-06 | -0.00476 | 0.02 | 9.1811 | 2.00E-06 |
| Gross chronic infarctions in subcortex | CALD1 | Tau | Inhibitory Neuron | Inh.15 | 0.012141 | 0.1454146 | -0.010121 | 0.004 | 1.10024 | 2.00E-06 | -0.00928 | 4.00E-03 | 1.0901 | 2.00E-06 |
| Gross chronic infarctions regardless of location | CALD1 | Amyloid | Astrocyte | Ast.5 | -0.041326 | 0.0037072 | -0.002005 | 0.004 | 0.79497 | 2.00E-06 | -0.00253 | 4.00E-03 | 0.793 | 2.00E-06 |
| Gross chronic infarctions regardless of location | CALD1 | Amyloid | Endothelial | End.3 | -0.118087 | 0.0009592 | 0.077413 | 0.004 | 1.29652 | 2.00E-06 | 0.05634 | 4.00E-03 | 1.3739 | 2.00E-06 |
| Gross chronic infarctions regardless of location | CALD1 | Amyloid | Oligodendrocytes | Oli.10 | -0.011106 | 0.1407259 | 0.001014 | 0.004 | 0.25951 | 2.00E-06 | 0.00389 | 4.00E-03 | 0.2605 | 2.00E-06 |
| Gross chronic infarctions regardless of location | CALD1 | Amyloid | Oligodendrocytes | Oli.11 | 0.007422 | 0.3621023 | -0.001334 | 0.008 | -0.34248 | 2.00E-06 | 0.00388 | 8.00E-03 | -0.3438 | 2.00E-06 |
| Gross chronic infarctions regardless of location | CALD1 | Amyloid | Oligodendrocytes | Oli.12 | 0.031559 | 0.0044031 | 0.004316 | 2.00E-06 | -0.22817 | 2.00E-06 | -0.01928 | 2.00E-06 | -0.2239 | 2.00E-06 |
| Gross chronic infarctions regardless of location | CALD1 | Amyloid | Oligodendrocytes | Oli.13 | 0.067172 | 5.56E-06 | 0.0083 | 0.012 | 0.09357 | 0.184 | 0.08148 | 0.156 | 0.1019 | 0.144 |
| Gross chronic infarctions regardless of location | CALD1 | Amyloid | Inhibitory Neuron | Inh.14 | -0.193466 | 0.0032097 | -0.031614 | 0.048 | 1.13012 | 2.00E-06 | -0.02878 | 4.80E-02 | 1.0985 | 2.00E-06 |
| Gross chronic infarctions regardless of location | CALD1 | Amyloid | Inhibitory Neuron | Inh.15 | 0.012141 | 0.1454146 | -0.008152 | 0.016 | -0.1073 | 0.024 | 0.07061 | 2.80E-02 | -0.1155 | 0.012 |
| Gross chronic infarctions regardless of location | CALD1 | Tau | Astrocyte | Ast.5 | -0.041326 | 0.0037072 | -0.002399 | 0.028 | 1.50515 | 2.00E-06 | -0.0016 | 2.80E-02 | 1.5027 | 2.00E-06 |
| Gross chronic infarctions regardless of location | CALD1 | Tau | Neutrophils | Neutrophils | 0.296428 | 0.19217 | -0.570168 | 0.044 | -0.06184 | 0.912 | 0.90216 | 0.552 | -0.632 | 0.548 |
| Gross chronic infarctions regardless of location | CALD1 | Tau | Oligodendrocytes | Oli.4 | 0.095207 | 2.49E-08 | -0.004239 | 0.044 | 2.46074 | 2.00E-06 | -0.00173 | 4.40E-02 | 2.4565 | 2.00E-06 |
| Gross chronic infarctions regardless of location | CALD1 | Tau | Oligodendrocytes | Oli.10 | -0.011106 | 0.1407259 | 0.002799 | 0.004 | 1.41925 | 2.00E-06 | 0.00197 | 4.00E-03 | 1.422 | 2.00E-06 |
| Gross chronic infarctions regardless of location | CALD1 | Tau | Oligodendrocytes | Oli.11 | 0.007422 | 0.3621023 | 0.002211 | 0.004 | 0.41719 | 2.00E-06 | 0.00527 | 4.00E-03 | 0.4194 | 2.00E-06 |
| Gross chronic infarctions regardless of location | CALD1 | Tau | Oligodendrocytes | Oli.12 | 0.031559 | 0.0044031 | 0.00359 | 0.04 | 0.98018 | 2.00E-06 | 0.00365 | 0.04 | 0.9838 | 2.00E-06 |
| Gross chronic infarctions regardless of location | CALD1 | Tau | Inhibitory Neuron | Inh.14 | -0.193466 | 0.0032097 | -0.038407 | 0.036 | 9.1699 | 2.00E-06 | -0.00421 | 3.60E-02 | 9.1315 | 2.00E-06 |
| Gross chronic infarctions regardless of location | CALD1 | Tau | Inhibitory Neuron | Inh.15 | 0.012141 | 0.1454146 | -0.008095 | 0.016 | 0.90518 | 2.00E-06 | -0.00902 | 1.60E-02 | 0.8971 | 2.00E-06 |
| Gross subacute infarctions in cortex | CALD1 | Amyloid | Astrocyte | Ast.10 | -0.010752 | 0.6156192 | 0.036998 | 0.004 | -2.60722 | 2.00E-06 | -0.01439 | 4.00E-03 | -2.5702 | 2.00E-06 |
| Gross subacute infarctions in cortex | CALD1 | Amyloid | Oligodendrocytes | Oli.3 | 0.033748 | 0.2042534 | -0.015062 | 0.044 | 2.14832 | 2.00E-06 | -0.00706 | 4.40E-02 | 2.1333 | 2.00E-06 |
| Gross subacute infarctions in cortex | CALD1 | Amyloid | Oligodendrocytes | Oli.10 | -0.011106 | 0.1407259 | -0.004297 | 2.00E-06 | 0.34398 | 2.00E-06 | -0.01265 | 2.00E-06 | 0.3397 | 2.00E-06 |
| Gross subacute infarctions in cortex | CALD1 | Amyloid | Oligodendrocytes | Oli.11 | 0.007422 | 0.3621023 | 0.002046 | 0.032 | 1.46289 | 2.00E-06 | 0.0014 | 3.20E-02 | 1.4649 | 2.00E-06 |
| Gross subacute infarctions in cortex | CALD1 | Amyloid | Inhibitory Neuron | Inh.15 | 0.012141 | 0.1454146 | 0.025233 | 2.00E-06 | 1.46622 | 2.00E-06 | 0.01692 | 2.00E-06 | 1.4915 | 2.00E-06 |
| Gross subacute infarctions in cortex | CALD1 | Amyloid | Inhibitory Neuron | Inh.16 | -0.006763 | 0.541546 | 0.011268 | 2.00E-06 | 1.04109 | 2.00E-06 | 0.01071 | 2.00E-06 | 1.0524 | 2.00E-06 |
| Gross subacute infarctions in cortex | CALD1 | Tau | Astrocyte | Ast.10 | -0.010752 | 0.6156192 | -0.081407 | 0.036 | -7.77381 | 2.00E-06 | 0.01036 | 3.60E-02 | -7.8552 | 2.00E-06 |
| Gross subacute infarctions in cortex | CALD1 | Tau | Oligodendrocytes | Oli.10 | -0.011106 | 0.1407259 | -0.011681 | 2.00E-06 | -0.23447 | 2.00E-06 | 0.04745 | 2.00E-06 | -0.2462 | 2.00E-06 |
| Gross subacute infarctions in cortex | CALD1 | Tau | Oligodendrocytes | Oli.11 | 0.007422 | 0.3621023 | -0.003558 | 0.02 | -0.26127 | 0.004 | 0.01343 | 0.02 | -0.2648 | 2.00E-06 |
| Gross subacute infarctions in cortex | CALD1 | Tau | Inhibitory Neuron | Inh.9 | 0.017696 | 0.4696703 | 0.0182 | 0.048 | 0.23892 | 0.224 | 0.07079 | 0.22 | 0.2571 | 0.172 |
| Gross subacute infarctions in cortex | CALD1 | Tau | Inhibitory Neuron | Inh.15 | 0.012141 | 0.1454146 | 0.024987 | 2.00E-06 | 0.23101 | 0.004 | 0.09761 | 4.00E-03 | 0.256 | 0.004 |
| Gross subacute infarctions in cortex | CALD1 | Tau | Inhibitory Neuron | Inh.16 | -0.006763 | 0.541546 | 0.012261 | 0.004 | -0.45809 | 2.00E-06 | -0.0275 | 4.00E-03 | -0.4458 | 2.00E-06 |
| Gross Subacute Infarctions in Subcortex | CALD1 | Amyloid | Oligodendrocytes | Oli.2 | 0.003272 | 0.7651719 | 0.010676 | 2.00E-06 | 1.09835 | 2.00E-06 | 0.00963 | 2.00E-06 | 1.109 | 2.00E-06 |
| Gross Subacute Infarctions in Subcortex | CALD1 | Amyloid | Oligodendrocytes | Oli.12 | 0.031559 | 0.0044031 | 0.003693 | 0.04 | 1.52139 | 2.00E-06 | 0.00242 | 0.04 | 1.5251 | 2.00E-06 |

| | | | | | | | | | | | | | | |
|---|---|---|---|---|---|---|---|---|---|---|---|---|---|---|
| Gross Subacute Infarctions in Subcortex | CALD1 | Tau | Oligodendrocytes | Oli.2 | 0.003272 | 0.7651719 | 0.011752 | 2.00E-06 | 0.95088 | 2.00E-06 | 0.01221 | 2.00E-06 | 0.9626 | 2.00E-06 |
| Gross Subacute Infarctions any location | CALD1 | Amyloid | Astrocyte | Ast.4 | 0.011323 | 0.3184088 | 0.002104 | 0.024 | 1.17348 | 2.00E-06 | 0.00179 | 2.40E-02 | 1.1756 | 2.00E-06 |
| Gross Subacute Infarctions any location | CALD1 | Amyloid | Endothelial | End.1 | -0.07079 | 0.0481156 | -0.064427 | 0.02 | 0.57577 | 0.068 | -0.12599 | 0.12 | 0.5113 | 0.1 |
| Gross Subacute Infarctions any location | CALD1 | Amyloid | Oligodendrocytes | Oli.10 | -0.011106 | 0.1407259 | -0.003462 | 2.00E-06 | 1.18823 | 2.00E-06 | -0.00292 | 2.00E-06 | 1.1848 | 2.00E-06 |
| Gross Subacute Infarctions any location | CALD1 | Amyloid | Oligodendrocytes | Oli.12 | 0.031559 | 0.0044031 | 0.002866 | 0.036 | 1.5413 | 2.00E-06 | 0.00186 | 3.60E-02 | 1.5442 | 2.00E-06 |
| Gross Subacute Infarctions any location | CALD1 | Amyloid | Inhibitory Neuron | Inh.15 | 0.012141 | 0.1454146 | 0.014876 | 2.00E-06 | 1.44871 | 2.00E-06 | 0.01016 | 2.00E-06 | 1.4636 | 2.00E-06 |
| Gross Subacute Infarctions any location | CALD1 | Amyloid | Inhibitory Neuron | Inh.16 | -0.006763 | 0.541546 | 0.006955 | 0.004 | 1.0967 | 2.00E-06 | 0.0063 | 4.00E-03 | 1.1037 | 2.00E-06 |
| Gross Subacute Infarctions any location | CALD1 | Tau | Oligodendrocytes | Oli.10 | -0.011106 | 0.1407259 | -0.008091 | 2.00E-06 | -1.07859 | 2.00E-06 | 0.00745 | 2.00E-06 | -1.0867 | 2.00E-06 |
| Gross Subacute Infarctions any location | CALD1 | Tau | Inhibitory Neuron | Inh.15 | 0.012141 | 0.1454146 | 0.014914 | 2.00E-06 | -0.32212 | 2.00E-06 | -0.04855 | 2.00E-06 | -0.3072 | 2.00E-06 |
| Gross Subacute Infarctions any location | CALD1 | Tau | Inhibitory Neuron | Inh.16 | -0.006763 | 0.541546 | 0.007775 | 0.008 | -0.94072 | 2.00E-06 | -0.00833 | 8.00E-03 | -0.9329 | 2.00E-06 |
| Gross Infarctions in Brainstem regardless of age | CALD1 | Amyloid | Astrocyte | Ast.1 | 0.014155 | 0.0727729 | -0.006764 | 2.00E-06 | 0.59197 | 2.00E-06 | -0.01156 | 2.00E-06 | 0.5852 | 2.00E-06 |
| Gross Infarctions in Brainstem regardless of age | CALD1 | Amyloid | Oligodendrocytes | Oli.10 | -0.011106 | 0.1407259 | -0.001884 | 0.036 | 1.99285 | 2.00E-06 | -0.00095 | 3.60E-02 | 1.991 | 2.00E-06 |
| Gross Infarctions in Brainstem regardless of age | CALD1 | Amyloid | Oligodendrocytes | Oli.11 | 0.007422 | 0.3621023 | -0.002133 | 0.012 | -0.41631 | 2.00E-06 | 0.0051 | 1.20E-02 | -0.4184 | 2.00E-06 |
| Gross Infarctions in Brainstem regardless of age | CALD1 | Amyloid | Inhibitory Neuron | Inh.15 | 0.012141 | 0.1454146 | 0.022207 | 0.004 | 0.71746 | 2.00E-06 | 0.03002 | 4.00E-03 | 0.7397 | 2.00E-06 |
| Gross Infarctions in Brainstem regardless of age | CALD1 | Tau | Oligodendrocytes | Oli.10 | -0.011106 | 0.1407259 | -0.005047 | 0.036 | 0.87311 | 2.00E-06 | -0.00581 | 3.60E-02 | 0.8681 | 2.00E-06 |
| Gross Infarctions in Brainstem regardless of age | CALD1 | Tau | Oligodendrocytes | Oli.11 | 0.007422 | 0.3621023 | 0.003343 | 0.016 | 1.68522 | 2.00E-06 | 0.00198 | 1.60E-02 | 1.6886 | 2.00E-06 |
| Gross Infarctions in Brainstem regardless of age | CALD1 | Tau | Inhibitory Neuron | Inh.15 | 0.012141 | 0.1454146 | 0.021947 | 0.004 | -1.13941 | 2.00E-06 | -0.01964 | 4.00E-03 | -1.1175 | 2.00E-06 |
| Gross Infarctions in Cortex regardless of age | CALD1 | Amyloid | Astrocyte | Ast.1 | 0.014155 | 0.0727729 | 0.003349 | 2.00E-06 | 0.43156 | 2.00E-06 | 0.0077 | 2.00E-06 | 0.4349 | 2.00E-06 |
| Gross Infarctions in Cortex regardless of age | CALD1 | Amyloid | Endothelial | End.3 | -0.118087 | 0.0009592 | 0.072819 | 0.004 | 1.83537 | 2.00E-06 | 0.03816 | 4.00E-03 | 1.9082 | 2.00E-06 |
| Gross Infarctions in Cortex regardless of age | CALD1 | Amyloid | Oligodendrocytes | Oli.9 | 0.00696 | 0.7332901 | -0.008963 | 0.032 | 0.58679 | 2.00E-06 | -0.01551 | 3.20E-02 | 0.5778 | 2.00E-06 |
| Gross Infarctions in Cortex regardless of age | CALD1 | Amyloid | Oligodendrocytes | Oli.10 | -0.011106 | 0.1407259 | -0.001554 | 0.004 | 0.86743 | 2.00E-06 | -0.00179 | 4.00E-03 | 0.8659 | 2.00E-06 |
| Gross Infarctions in Cortex regardless of age | CALD1 | Amyloid | Oligodendrocytes | Oli.11 | 0.007422 | 0.3621023 | 0.002113 | 0.012 | 0.49788 | 2.00E-06 | 0.00423 | 1.20E-02 | 0.5 | 2.00E-06 |
| Gross Infarctions in Cortex regardless of age | CALD1 | Amyloid | Oligodendrocytes | Oli.12 | 0.031559 | 0.0044031 | 0.00359 | 2.00E-06 | 0.94312 | 2.00E-06 | 0.00379 | 2.00E-06 | 0.9467 | 2.00E-06 |
| Gross Infarctions in Cortex regardless of age | CALD1 | Amyloid | Oligodendrocytes | Oli.13 | 0.067172 | 5.56E-06 | 0.005595 | 0.008 | -1.12022 | 2.00E-06 | -0.00502 | 8.00E-03 | -1.1146 | 2.00E-06 |
| Gross Infarctions in Cortex regardless of age | CALD1 | Amyloid | Inhibitory Neuron | Inh.2 | -0.001096 | 0.9543969 | 0.006097 | 0.004 | 0.53521 | 2.00E-06 | 0.01126 | 4.00E-03 | 0.5413 | 2.00E-06 |
| Gross Infarctions in Cortex regardless of age | CALD1 | Amyloid | Inhibitory Neuron | Inh.6 | 0.006364 | 0.6438658 | 0.001276 | 0.04 | 0.63066 | 2.00E-06 | 0.00202 | 0.04 | 0.6319 | 2.00E-06 |
| Gross Infarctions in Cortex regardless of age | CALD1 | Amyloid | Inhibitory Neuron | Inh.15 | 0.012141 | 0.1454146 | 0.023534 | 2.00E-06 | 0.54127 | 2.00E-06 | 0.04167 | 2.00E-06 | 0.5648 | 2.00E-06 |
| Gross Infarctions in Cortex regardless of age | CALD1 | Amyloid | Inhibitory Neuron | Inh.16 | -0.006763 | 0.541546 | 0.007903 | 2.00E-06 | 0.44286 | 2.00E-06 | 0.01753 | 2.00E-06 | 0.4508 | 2.00E-06 |
| Gross Infarctions in Cortex regardless of age | CALD1 | Tau | Oligodendrocytes | Oli.10 | -0.011106 | 0.1407259 | -0.004055 | 0.004 | 0.06584 | 0.224 | -0.06563 | 0.244 | 0.0618 | 0.24 |
| Gross Infarctions in Cortex regardless of age | CALD1 | Tau | Oligodendrocytes | Oli.11 | 0.007422 | 0.3621023 | -0.003747 | 2.00E-06 | -0.13116 | 0.024 | 0.02778 | 0.02 | -0.1349 | 0.02 |
| Gross Infarctions in Cortex regardless of age | CALD1 | Tau | Oligodendrocytes | Oli.12 | 0.031559 | 0.0044031 | 0.003802 | 0.032 | 0.15978 | 0.068 | 0.02324 | 8.80E-02 | 0.1636 | 0.056 |
| Gross Infarctions in Cortex regardless of age | CALD1 | Tau | Oligodendrocytes | Oli.13 | 0.067172 | 5.56E-06 | 0.013007 | 0.012 | -2.87929 | 2.00E-06 | -0.00454 | 1.20E-02 | -2.8663 | 2.00E-06 |
| Gross Infarctions in Cortex regardless of age | CALD1 | Tau | Inhibitory Neuron | Inh.2 | -0.001096 | 0.9543969 | 0.012532 | 0.004 | 0.41731 | 2.00E-06 | 0.02916 | 4.00E-03 | 0.4298 | 2.00E-06 |
| Gross Infarctions in Cortex regardless of age | CALD1 | Tau | Inhibitory Neuron | Inh.12 | 0.008658 | 0.6149502 | 0.01159 | 0.048 | 0.20742 | 0.128 | 0.05292 | 0.16 | 0.219 | 0.12 |

| | | | | | | | | | | | | | | |
|---|---|---|---|---|---|---|---|---|---|---|---|---|---|---|
| Gross Infarctions in Cortex regardless of age | CALD1 | Tau | Inhibitory Neuron | Inh.15 | 0.012141 | 0.1454146 | 0.022638 | 2.00E-06 | 0.63594 | 2.00E-06 | 0.03437 | 2.00E-06 | 0.6586 | 2.00E-06 |
| Gross Infarctions in Cortex regardless of age | CALD1 | Tau | Inhibitory Neuron | Inh.16 | -0.006763 | 0.541546 | 0.008489 | 0.004 | -0.1658 | 0.092 | -0.05396 | 0.104 | -0.1573 | 0.1 |
| Gross infarctions in subcortex regardless of age | CALD1 | Amyloid | Endothelial | End.3 | -0.118087 | 0.0009592 | 0.069282 | 0.02 | 1.89504 | 2.00E-06 | 0.03527 | 0.02 | 1.9643 | 2.00E-06 |
| Gross infarctions in subcortex regardless of age | CALD1 | Amyloid | Oligodendrocytes | Oli.2 | 0.003272 | 0.7651719 | 0.00365 | 0.012 | 0.38557 | 2.00E-06 | 0.00938 | 1.20E-02 | 0.3892 | 2.00E-06 |
| Gross infarctions in subcortex regardless of age | CALD1 | Amyloid | Oligodendrocytes | Oli.4 | 0.095207 | 2.49E-08 | -0.006788 | 0.02 | 2.89286 | 2.00E-06 | -0.00235 | 0.02 | 2.8861 | 2.00E-06 |
| Gross infarctions in subcortex regardless of age | CALD1 | Amyloid | Oligodendrocytes | Oli.11 | 0.007422 | 0.3621023 | -0.001392 | 0.008 | -0.33559 | 2.00E-06 | 0.00413 | 8.00E-03 | -0.337 | 2.00E-06 |
| Gross infarctions in subcortex regardless of age | CALD1 | Amyloid | Oligodendrocytes | Oli.12 | 0.031559 | 0.0044031 | 0.002835 | 0.004 | 0.39332 | 2.00E-06 | 0.00716 | 4.00E-03 | 0.3962 | 2.00E-06 |
| Gross infarctions in subcortex regardless of age | CALD1 | Amyloid | Oligodendrocytes | Oli.13 | 0.067172 | 5.56E-06 | 0.008014 | 0.02 | 0.36542 | 2.00E-06 | 0.02146 | 0.02 | 0.3734 | 2.00E-06 |
| Gross infarctions in subcortex regardless of age | CALD1 | Tau | Oligodendrocytes | Oli.2 | 0.003272 | 0.7651719 | 0.00377 | 0.012 | 1.58624 | 2.00E-06 | 0.00237 | 1.20E-02 | 1.59 | 2.00E-06 |
| Gross infarctions in subcortex regardless of age | CALD1 | Tau | Oligodendrocytes | Oli.4 | 0.095207 | 2.49E-08 | -0.005989 | 0.028 | 2.29639 | 2.00E-06 | -0.00262 | 2.80E-02 | 2.2904 | 2.00E-06 |
| Gross infarctions in subcortex regardless of age | CALD1 | Tau | Oligodendrocytes | Oli.11 | 0.007422 | 0.3621023 | 0.002166 | 0.016 | 0.971 | 2.00E-06 | 0.00223 | 1.60E-02 | 0.9732 | 2.00E-06 |
| Gross infarctions in subcortex regardless of age | CALD1 | Tau | Oligodendrocytes | Oli.12 | 0.031559 | 0.0044031 | 0.002581 | 0.04 | 1.17254 | 2.00E-06 | 0.0022 | 0.04 | 1.1751 | 2.00E-06 |
| Micro Acute Infarctions in Cortex | CALD1 | Amyloid | Inhibitory Neuron | Inh.15 | 0.012141 | 0.1454146 | 0.021505 | 0.032 | 0.47947 | 0.008 | 0.04293 | 3.60E-02 | 0.501 | 0.004 |
| Micro Acute Infarctions in Cortex | CALD1 | Amyloid | Inhibitory Neuron | Inh.16 | -0.006763 | 0.541546 | 0.017534 | 0.004 | -0.09189 | 0.576 | -0.23582 | 0.644 | -0.0744 | 0.64 |
| Micro Acute Infarctions in Cortex | CALD1 | Tau | Inhibitory Neuron | Inh.15 | 0.012141 | 0.1454146 | 0.020918 | 0.032 | -0.27565 | 0.24 | -0.08212 | 0.292 | -0.2547 | 0.268 |
| Micro Acute Infarctions in Cortex | CALD1 | Tau | Inhibitory Neuron | Inh.16 | -0.006763 | 0.541546 | 0.018384 | 0.008 | -1.31583 | 2.00E-06 | -0.01417 | 8.00E-03 | -1.2974 | 2.00E-06 |
| Micro Acute Infarctions in Subcortex | CALD1 | Amyloid | Astrocyte | Ast.4 | 0.011323 | 0.3184088 | 0.005836 | 0.024 | 2.52249 | 2.00E-06 | 0.00231 | 2.40E-02 | 2.5283 | 2.00E-06 |
| Micro Acute Infarctions in Subcortex | CALD1 | Amyloid | Inhibitory Neuron | Inh.2 | -0.001096 | 0.9543969 | 0.017999 | 2.00E-06 | -1.06837 | 2.00E-06 | -0.01714 | 2.00E-06 | -1.0504 | 2.00E-06 |
| Micro Acute Infarctions in Subcortex | CALD1 | Amyloid | Inhibitory Neuron | Inh.12 | 0.008658 | 0.6149502 | 0.015034 | 0.048 | -0.89912 | 2.00E-06 | -0.01701 | 4.80E-02 | -0.8841 | 2.00E-06 |
| Micro Acute Infarctions in Subcortex | CALD1 | Tau | Inhibitory Neuron | Inh.2 | -0.001096 | 0.9543969 | 0.03574 | 2.00E-06 | -0.7244 | 0.04 | -0.0519 | 5.60E-02 | -0.6887 | 0.056 |
| Micro Acute Infarctions in Subcortex | CALD1 | Tau | Inhibitory Neuron | Inh.12 | 0.008658 | 0.6149502 | 0.031428 | 0.048 | -0.89633 | 0.008 | -0.03634 | 6.40E-02 | -0.8649 | 0.016 |
| Micro Acute Infarctions regardless of location | CALD1 | Amyloid | Astrocyte | Ast.1 | 0.014155 | 0.0727729 | -0.011526 | 2.00E-06 | -1.16409 | 2.00E-06 | 0.0098 | 2.00E-06 | -1.1756 | 2.00E-06 |
| Micro Acute Infarctions regardless of location | CALD1 | Amyloid | Astrocyte | Ast.4 | 0.011323 | 0.3184088 | 0.003304 | 0.048 | 1.16199 | 2.00E-06 | 0.00284 | 4.80E-02 | 1.1653 | 2.00E-06 |
| Micro Acute Infarctions regardless of location | CALD1 | Amyloid | Endothelial | Venule | -0.054562 | 0.1256212 | 0.054367 | 0.036 | -2.04611 | 0.004 | -0.0273 | 0.04 | -1.9917 | 0.004 |
| Micro Acute Infarctions regardless of location | CALD1 | Amyloid | Oligodendrocytes | Oli.1 | -0.01883 | 0.3882736 | 0.015975 | 0.02 | 3.07046 | 2.00E-06 | 0.00518 | 0.02 | 3.0864 | 2.00E-06 |
| Micro Acute Infarctions regardless of location | CALD1 | Amyloid | Oligodendrocytes | Oli.12 | 0.031559 | 0.0044031 | 0.006418 | 0.016 | -0.05226 | 0.756 | -0.14 | 0.78 | -0.0458 | 0.772 |
| Micro Acute Infarctions regardless of location | CALD1 | Amyloid | Inhibitory Neuron | Inh.15 | 0.012141 | 0.1454146 | 0.018722 | 0.024 | -0.19736 | 0.124 | -0.1048 | 0.184 | -0.1786 | 0.16 |
| Micro Acute Infarctions regardless of location | CALD1 | Tau | Oligodendrocytes | Oli.12 | 0.031559 | 0.0044031 | 0.00639 | 0.048 | -0.47884 | 0.012 | -0.01352 | 0.06 | -0.4724 | 0.012 |
| Micro Acute Infarctions regardless of location | CALD1 | Tau | Inhibitory Neuron | Inh.15 | 0.012141 | 0.1454146 | 0.018149 | 0.024 | -0.3673 | 0.012 | -0.05198 | 4.40E-02 | -0.3492 | 0.02 |
| Micro Chronic Infarctions in Cortex | CALD1 | Amyloid | Endothelial | End.3 | -0.118087 | 0.0009592 | 0.124865 | 0.008 | 0.51888 | 0.168 | 0.19397 | 0.104 | 0.6437 | 0.096 |
| Micro Chronic Infarctions in Cortex | CALD1 | Amyloid | Inhibitory Neuron | Inh.12 | 0.008658 | 0.6149502 | -0.00859 | 0.032 | 0.77216 | 2.00E-06 | -0.01125 | 3.20E-02 | 0.7636 | 2.00E-06 |
| Micro Chronic Infarctions in Cortex | CALD1 | Tau | Endothelial | Venule | -0.054562 | 0.1256212 | 0.07677 | 0.04 | -1.59943 | 2.00E-06 | -0.05042 | 0.04 | -1.5227 | 2.00E-06 |
| Micro Chronic Infarctions in Cortex | CALD1 | Tau | Inhibitory Neuron | Inh.12 | 0.008658 | 0.6149502 | -0.016838 | 0.032 | -0.63167 | 2.00E-06 | 0.02596 | 3.20E-02 | -0.6485 | 2.00E-06 |
| Micro Chronic Infarctions in Subcortex | CALD1 | Amyloid | Astrocyte | Ast.5 | -0.041326 | 0.0037072 | 0.002421 | 0.036 | 1.11855 | 2.00E-06 | 0.00216 | 3.60E-02 | 1.121 | 2.00E-06 |

| | | | | | | | | | | | | | | |
|---|---|---|---|---|---|---|---|---|---|---|---|---|---|---|
| Micro Chronic Infarctions in Subcortex | CALD1 | Amyloid | Endothelial | End.3 | -0.118087 | 0.0009592 | 0.116869 | 0.004 | 1.3468 | 0.004 | 0.07985 | 8.00E-03 | 1.4637 | 0.004 |
| Micro Chronic Infarctions in Subcortex | CALD1 | Amyloid | Oligodendrocytes | Oli.1 | -0.01883 | 0.3882736 | -0.008671 | 0.012 | -0.07199 | 0.516 | 0.1075 | 0.476 | -0.0807 | 0.464 |
| Micro Chronic Infarctions in Subcortex | CALD1 | Amyloid | Oligodendrocytes | Oli.2 | 0.003272 | 0.7651719 | -0.006845 | 2.00E-06 | -0.94895 | 2.00E-06 | 0.00716 | 2.00E-06 | -0.9558 | 2.00E-06 |
| Micro Chronic Infarctions in Subcortex | CALD1 | Amyloid | Oligodendrocytes | Oli.11 | 0.007422 | 0.3621023 | 0.001911 | 2.00E-06 | -0.38183 | 2.00E-06 | -0.00503 | 2.00E-06 | -0.3799 | 2.00E-06 |
| Micro Chronic Infarctions in Subcortex | CALD1 | Amyloid | Inhibitory Neuron | Inh.16 | -0.006763 | 0.541546 | 0.005776 | 0.012 | -0.19004 | 0.032 | -0.03135 | 4.80E-02 | -0.1843 | 0.036 |
| Micro Chronic Infarctions in Subcortex | CALD1 | Tau | Oligodendrocytes | Oli.2 | 0.003272 | 0.7651719 | -0.007657 | 2.00E-06 | -0.60915 | 2.00E-06 | 0.01241 | 2.00E-06 | -0.6168 | 2.00E-06 |
| Micro Chronic Infarctions in Subcortex | CALD1 | Tau | Oligodendrocytes | Oli.11 | 0.007422 | 0.3621023 | -0.003056 | 2.00E-06 | 0.35589 | 2.00E-06 | -0.00866 | 2.00E-06 | 0.3528 | 2.00E-06 |
| Micro Chronic Infarctions in Subcortex | CALD1 | Tau | Inhibitory Neuron | Inh.16 | -0.006763 | 0.541546 | 0.00585 | 0.016 | 0.00584 | 0.952 | 0.50048 | 0.992 | 0.0117 | 0.992 |
| Chronic microinfarcts (regardless of location) | CALD1 | Amyloid | Endothelial | End.3 | -0.118087 | 0.0009592 | 0.135287 | 0.004 | 0.71499 | 0.024 | 0.15911 | 1.20E-02 | 0.8503 | 0.008 |
| Chronic microinfarcts (regardless of location) | CALD1 | Amyloid | Endothelial | Venule | -0.054562 | 0.1256212 | 0.049435 | 0.048 | -0.60061 | 0.064 | -0.08969 | 0.108 | -0.5512 | 0.076 |
| Chronic microinfarcts (regardless of location) | CALD1 | Amyloid | Oligodendrocytes | Oli.2 | 0.003272 | 0.7651719 | -0.003786 | 0.016 | -0.32776 | 2.00E-06 | 0.01142 | 1.60E-02 | -0.3315 | 2.00E-06 |
| Chronic microinfarcts (regardless of location) | CALD1 | Amyloid | Inhibitory Neuron | Inh.15 | 0.012141 | 0.1454146 | 0.009573 | 0.004 | 0.03708 | 0.456 | 0.20522 | 0.384 | 0.0466 | 0.38 |
| Chronic microinfarcts (regardless of location) | CALD1 | Amyloid | Inhibitory Neuron | Inh.16 | -0.006763 | 0.541546 | 0.006024 | 0.016 | 0.04114 | 0.544 | 0.12772 | 0.528 | 0.0472 | 0.512 |
| Chronic microinfarcts (regardless of location) | CALD1 | Tau | Astrocyte | Ast.7 | 0.214643 | 8.29E-05 | -0.094758 | 0.012 | -2.01369 | 0.032 | 0.04494 | 4.40E-02 | -2.1084 | 0.032 |
| Chronic microinfarcts (regardless of location) | CALD1 | Tau | Endothelial | Venule | -0.054562 | 0.1256212 | 0.065798 | 0.04 | -1.4444 | 2.00E-06 | -0.04773 | 0.04 | -1.3786 | 2.00E-06 |
| Chronic microinfarcts (regardless of location) | CALD1 | Tau | Oligodendrocytes | Oli.2 | 0.003272 | 0.7651719 | -0.004102 | 0.016 | -0.55582 | 2.00E-06 | 0.00733 | 1.60E-02 | -0.5599 | 2.00E-06 |
| Chronic microinfarcts (regardless of location) | CALD1 | Tau | Inhibitory Neuron | Inh.15 | 0.012141 | 0.1454146 | 0.009528 | 0.004 | -1.15366 | 2.00E-06 | -0.00833 | 4.00E-03 | -1.1441 | 2.00E-06 |
| Chronic microinfarcts (regardless of location) | CALD1 | Tau | Inhibitory Neuron | Inh.16 | -0.006763 | 0.541546 | 0.006379 | 0.02 | -0.49823 | 2.00E-06 | -0.01297 | 0.02 | -0.4919 | 2.00E-06 |
| Micro subacute infarctions in cortex | CALD1 | Amyloid | Astrocyte | Ast.4 | 0.011323 | 0.3184088 | 0.007615 | 0.004 | -0.06964 | 0.648 | -0.12279 | 0.684 | -0.062 | 0.688 |
| Micro subacute infarctions in cortex | CALD1 | Amyloid | Astrocyte | Ast.5 | -0.041326 | 0.0037072 | 0.004389 | 0.024 | -1.42713 | 2.00E-06 | -0.00309 | 2.40E-02 | -1.4227 | 2.00E-06 |
| Micro subacute infarctions in cortex | CALD1 | Amyloid | Oligodendrocytes | Oli.10 | -0.011106 | 0.1407259 | 0.004542 | 0.004 | 1.34958 | 2.00E-06 | 0.00335 | 4.00E-03 | 1.3541 | 2.00E-06 |
| Micro subacute infarctions in cortex | CALD1 | Amyloid | Oligodendrocytes | Oli.13 | 0.067172 | 5.56E-06 | 0.02278 | 0.036 | 0.70273 | 0.244 | 0.0314 | 0.26 | 0.7255 | 0.232 |
| Micro subacute infarctions in cortex | CALD1 | Amyloid | Inhibitory Neuron | Inh.6 | 0.006364 | 0.6438658 | -0.005945 | 0.016 | 1.22414 | 2.00E-06 | -0.00488 | 1.60E-02 | 1.2182 | 2.00E-06 |
| Micro subacute infarctions in cortex | CALD1 | Amyloid | Inhibitory Neuron | Inh.12 | 0.008658 | 0.6149502 | 0.012906 | 0.032 | 0.34847 | 0.28 | 0.03571 | 0.308 | 0.3614 | 0.276 |
| Micro subacute infarctions in cortex | CALD1 | Amyloid | Inhibitory Neuron | Inh.15 | 0.012141 | 0.1454146 | 0.041464 | 2.00E-06 | 0.50054 | 0.008 | 0.0765 | 4.00E-03 | 0.542 | 0.004 |
| Micro subacute infarctions in cortex | CALD1 | Amyloid | Inhibitory Neuron | Inh.16 | -0.006763 | 0.541546 | 0.01194 | 0.036 | 0.9819 | 2.00E-06 | 0.01201 | 3.60E-02 | 0.9938 | 2.00E-06 |
| Micro subacute infarctions in cortex | CALD1 | Tau | Oligodendrocytes | Oli.10 | -0.011106 | 0.1407259 | 0.013849 | 2.00E-06 | 0.85652 | 2.00E-06 | 0.01591 | 2.00E-06 | 0.8704 | 2.00E-06 |
| Micro subacute infarctions in cortex | CALD1 | Tau | Oligodendrocytes | Oli.13 | 0.067172 | 5.56E-06 | 0.051852 | 0.044 | 2.52662 | 0.044 | 0.02011 | 8.40E-02 | 2.5785 | 0.04 |
| Micro subacute infarctions in cortex | CALD1 | Tau | Inhibitory Neuron | Inh.12 | 0.008658 | 0.6149502 | 0.027576 | 0.028 | -0.49078 | 0.272 | -0.05953 | 0.308 | -0.4632 | 0.296 |
| Micro subacute infarctions in cortex | CALD1 | Tau | Inhibitory Neuron | Inh.15 | 0.012141 | 0.1454146 | 0.040164 | 2.00E-06 | 0.42086 | 0.152 | 0.08712 | 0.108 | 0.461 | 0.108 |
| Micro subacute infarctions in cortex | CALD1 | Tau | Inhibitory Neuron | Inh.16 | -0.006763 | 0.541546 | 0.012229 | 0.044 | 0.86756 | 0.016 | 0.0139 | 0.06 | 0.8798 | 0.016 |
| Micro Subacute Infarctions in Subcortex | CALD1 | Amyloid | Astrocyte | Ast.1 | 0.014155 | 0.0727729 | -0.00761 | 2.00E-06 | -1.83603 | 2.00E-06 | 0.00413 | 2.00E-06 | -1.8436 | 2.00E-06 |
| Micro Subacute Infarctions in Subcortex | CALD1 | Amyloid | Fibroblast | Fib.2 | -0.068416 | 0.55371 | 0.104583 | 0.016 | -2.43114 | 2.00E-06 | -0.04495 | 1.60E-02 | -2.3266 | 2.00E-06 |
| Micro Subacute Infarctions in Subcortex | CALD1 | Amyloid | Oligodendrocytes | Oli.9 | 0.00696 | 0.7332901 | -0.011382 | 0.012 | -2.0341 | 2.00E-06 | 0.00556 | 1.20E-02 | -2.0455 | 2.00E-06 |

| | | | | | | | | | | | | | | |
|---|---|---|---|---|---|---|---|---|---|---|---|---|---|---|
| Micro Subacute Infarctions in Subcortex | CALD1 | Amyloid | Oligodendrocytes | Oli.11 | 0.007422 | 0.3621023 | 0.002522 | 2.00E-06 | -0.88692 | 2.00E-06 | -0.00285 | 2.00E-06 | -0.8844 | 2.00E-06 |
| Micro Subacute Infarctions in Subcortex | CALD1 | Amyloid | Inhibitory Neuron | Inh.15 | 0.012141 | 0.1454146 | -0.014935 | 0.04 | -1.54678 | 2.00E-06 | 0.00956 | 0.04 | -1.5617 | 2.00E-06 |
| Micro Subacute Infarctions in Subcortex | CALD1 | Amyloid | Inhibitory Neuron | Inh.16 | -0.006763 | 0.541546 | 0.008444 | 0.028 | -1.51337 | 2.00E-06 | -0.00561 | 2.80E-02 | -1.5049 | 2.00E-06 |
| Micro Subacute Infarctions in Subcortex | CALD1 | Tau | Endothelial | Arteriole | -0.064949 | 0.3277707 | 0.133464 | 0.036 | 2.86361 | 2.00E-06 | 0.04453 | 3.60E-02 | 2.9971 | 2.00E-06 |
| Micro Subacute Infarctions in Subcortex | CALD1 | Tau | Oligodendrocytes | Oli.11 | 0.007422 | 0.3621023 | -0.003912 | 2.00E-06 | 0.51465 | 2.00E-06 | -0.00766 | 2.00E-06 | 0.5107 | 2.00E-06 |
| Micro Subacute Infarctions in Subcortex | CALD1 | Tau | Inhibitory Neuron | Inh.15 | 0.012141 | 0.1454146 | -0.014467 | 0.04 | -1.43568 | 2.00E-06 | 0.00998 | 0.04 | -1.4501 | 2.00E-06 |
| Micro Subacute Infarctions in Subcortex | CALD1 | Tau | Inhibitory Neuron | Inh.16 | -0.006763 | 0.541546 | 0.008522 | 0.032 | -1.07086 | 2.00E-06 | -0.00802 | 3.20E-02 | -1.0623 | 2.00E-06 |
| Micro subacute infarctions regardless of location | CALD1 | Amyloid | Astrocyte | Ast.1 | 0.014155 | 0.0727729 | -0.00698 | 2.00E-06 | -1.52703 | 2.00E-06 | 0.00455 | 2.00E-06 | -1.534 | 2.00E-06 |
| Micro subacute infarctions regardless of location | CALD1 | Amyloid | Astrocyte | Ast.4 | 0.011323 | 0.3184088 | 0.002682 | 0.032 | -1.66848 | 2.00E-06 | -0.00161 | 3.20E-02 | -1.6658 | 2.00E-06 |
| Micro subacute infarctions regardless of location | CALD1 | Amyloid | Oligodendrocytes | Oli.10 | -0.011106 | 0.1407259 | 0.001246 | 0.024 | -0.54469 | 2.00E-06 | -0.00229 | 2.40E-02 | -0.5434 | 2.00E-06 |
| Micro subacute infarctions regardless of location | CALD1 | Amyloid | Oligodendrocytes | Oli.11 | 0.007422 | 0.3621023 | 0.001565 | 0.004 | -1.24291 | 2.00E-06 | -0.00126 | 4.00E-03 | -1.2413 | 2.00E-06 |
| Micro subacute infarctions regardless of location | CALD1 | Amyloid | Inhibitory Neuron | Inh.3 | 0.034572 | 0.2877106 | -0.010054 | 0.048 | -1.31985 | 2.00E-06 | 0.00756 | 4.80E-02 | -1.3299 | 2.00E-06 |
| Micro subacute infarctions regardless of location | CALD1 | Amyloid | Inhibitory Neuron | Inh.16 | -0.006763 | 0.541546 | 0.011159 | 2.00E-06 | -1.05448 | 2.00E-06 | -0.0107 | 2.00E-06 | -1.0433 | 2.00E-06 |
| Micro subacute infarctions regardless of location | CALD1 | Tau | Endothelial | Arteriole | -0.064949 | 0.3277707 | 0.145433 | 0.032 | 1.77857 | 0.024 | 0.07559 | 5.60E-02 | 1.924 | 0.024 |
| Micro subacute infarctions regardless of location | CALD1 | Tau | Oligodendrocytes | Oli.10 | -0.011106 | 0.1407259 | 0.003426 | 0.024 | 0.46789 | 2.00E-06 | 0.00727 | 2.40E-02 | 0.4713 | 2.00E-06 |
| Micro subacute infarctions regardless of location | CALD1 | Tau | Oligodendrocytes | Oli.11 | 0.007422 | 0.3621023 | -0.002354 | 0.004 | 0.1692 | 2.00E-06 | -0.01411 | 8.00E-03 | 0.1668 | 0.004 |
| Micro subacute infarctions regardless of location | CALD1 | Tau | Inhibitory Neuron | Inh.16 | -0.006763 | 0.541546 | 0.010996 | 0.004 | -0.34369 | 0.024 | -0.03305 | 3.20E-02 | -0.3327 | 0.028 |
| Micro Infarctions in Brainstem regardless of age | CALD1 | Amyloid | Astrocyte | Ast.4 | 0.011323 | 0.3184088 | -0.00384 | 0.024 | -2.60077 | 2.00E-06 | 0.00147 | 2.40E-02 | -2.6046 | 2.00E-06 |
| Micro Infarctions in Brainstem regardless of age | CALD1 | Amyloid | Oligodendrocytes | Oli.10 | -0.011106 | 0.1407259 | 0.001853 | 0.04 | -1.33504 | 2.00E-06 | -0.00139 | 0.04 | -1.3332 | 2.00E-06 |
| Micro Infarctions in Brainstem regardless of age | CALD1 | Amyloid | Inhibitory Neuron | Inh.3 | 0.034572 | 0.2877106 | -0.022824 | 0.02 | -1.86894 | 2.00E-06 | 0.01207 | 0.02 | -1.8918 | 2.00E-06 |
| Micro Infarctions in Brainstem regardless of age | CALD1 | Amyloid | Inhibitory Neuron | Inh.16 | -0.006763 | 0.541546 | 0.012949 | 0.008 | -1.60784 | 2.00E-06 | -0.00812 | 8.00E-03 | -1.5949 | 2.00E-06 |
| Micro Infarctions in Brainstem regardless of age | CALD1 | Tau | Oligodendrocytes | Oli.10 | -0.011106 | 0.1407259 | 0.005116 | 0.04 | -0.58071 | 2.00E-06 | -0.00889 | 0.04 | -0.5756 | 2.00E-06 |
| Micro Infarctions in Brainstem regardless of age | CALD1 | Tau | Inhibitory Neuron | Inh.16 | -0.006763 | 0.541546 | 0.013329 | 0.012 | -2.02082 | 2.00E-06 | -0.00664 | 1.20E-02 | -2.0075 | 2.00E-06 |
| Micro subacute infarctions regardless of age | CALD1 | Amyloid | Astrocyte | Ast.1 | 0.014155 | 0.0727729 | -0.00218 | 0.044 | 1.18268 | 2.00E-06 | -0.00185 | 4.40E-02 | 1.1805 | 2.00E-06 |
| Micro subacute infarctions regardless of age | CALD1 | Amyloid | Astrocyte | Ast.4 | 0.011323 | 0.3184088 | 0.00192 | 0.016 | 0.42425 | 2.00E-06 | 0.00451 | 1.60E-02 | 0.4262 | 2.00E-06 |
| Micro subacute infarctions regardless of age | CALD1 | Amyloid | Astrocyte | Ast.6 | -0.154321 | 1.89E-08 | -0.009508 | 0.036 | 1.16948 | 2.00E-06 | -0.0082 | 3.60E-02 | 1.16 | 2.00E-06 |
| Micro subacute infarctions regardless of age | CALD1 | Amyloid | Endothelial | End.3 | -0.118087 | 0.0009592 | 0.105216 | 0.004 | 1.55308 | 2.00E-06 | 0.06345 | 4.00E-03 | 1.6583 | 2.00E-06 |
| Micro subacute infarctions regardless of age | CALD1 | Amyloid | Inhibitory Neuron | Inh.15 | 0.012141 | 0.1454146 | 0.015143 | 2.00E-06 | 0.6379 | 2.00E-06 | 0.02319 | 2.00E-06 | 0.653 | 2.00E-06 |
| Micro subacute infarctions regardless of age | CALD1 | Amyloid | Inhibitory Neuron | Inh.16 | -0.006763 | 0.541546 | 0.006474 | 0.008 | 0.60602 | 2.00E-06 | 0.01057 | 8.00E-03 | 0.6125 | 2.00E-06 |
| Micro subacute infarctions regardless of age | CALD1 | Tau | Astrocyte | Ast.7 | 0.214643 | 8.29E-05 | -0.121179 | 0.032 | -2.06838 | 0.028 | 0.05534 | 5.20E-02 | -2.1896 | 0.02 |
| Micro subacute infarctions regardless of age | CALD1 | Tau | Endothelial | Venule | -0.054562 | 0.1256212 | 0.076901 | 0.04 | -1.64445 | 2.00E-06 | -0.04906 | 0.04 | -1.5675 | 2.00E-06 |
| Micro subacute infarctions regardless of age | CALD1 | Tau | Inhibitory Neuron | Inh.15 | 0.012141 | 0.1454146 | 0.015153 | 2.00E-06 | -0.50527 | 2.00E-06 | -0.03092 | 2.00E-06 | -0.4901 | 2.00E-06 |
| Micro subacute infarctions regardless of age | CALD1 | Tau | Inhibitory Neuron | Inh.16 | -0.006763 | 0.541546 | 0.007145 | 0.012 | -0.71732 | 2.00E-06 | -0.01006 | 1.20E-02 | -0.7102 | 2.00E-06 |
| Micro Infarctions in Subcortex regardless of age | CALD1 | Amyloid | Astrocyte | Ast.1 | 0.014155 | 0.0727729 | -0.00336 | 2.00E-06 | -0.57685 | 2.00E-06 | 0.00579 | 2.00E-06 | -0.5802 | 2.00E-06 |

| | | | | | | | | | | | | | | |
|---|---|---|---|---|---|---|---|---|---|---|---|---|---|---|
| Micro Infarctions in Subcortex regardless of age | CALD1 | Amyloid | Astrocyte | Ast.6 | -0.154321 | 1.89E-08 | 0.007987 | 0.032 | -1.38783 | 2.00E-06 | -0.00579 | 3.20E-02 | -1.3798 | 2.00E-06 |
| Micro Infarctions in Subcortex regardless of age | CALD1 | Amyloid | Endothelial | End.3 | -0.118087 | 0.0009592 | 0.088533 | 0.02 | 1.18868 | 0.008 | 0.06932 | 2.80E-02 | 1.2772 | 0.008 |
| Micro Infarctions in Subcortex regardless of age | CALD1 | Amyloid | Endothelial | Venule | -0.054562 | 0.1256212 | 0.040144 | 0.032 | -1.27673 | 2.00E-06 | -0.03246 | 3.20E-02 | -1.2366 | 2.00E-06 |
| Micro Infarctions in Subcortex regardless of age | CALD1 | Amyloid | Microglia | Mic.3 | 0.022705 | 0.39696 | -0.010553 | 0.028 | -0.99197 | 2.00E-06 | 0.01053 | 2.80E-02 | -1.0025 | 2.00E-06 |
| Micro Infarctions in Subcortex regardless of age | CALD1 | Amyloid | Oligodendrocytes | Oli.2 | 0.003272 | 0.7651719 | -0.00384 | 0.024 | -0.60898 | 2.00E-06 | 0.00627 | 2.40E-02 | -0.6128 | 2.00E-06 |
| Micro Infarctions in Subcortex regardless of age | CALD1 | Amyloid | Oligodendrocytes | Oli.11 | 0.007422 | 0.3621023 | 0.001647 | 2.00E-06 | -0.15929 | 2.00E-06 | -0.01045 | 2.00E-06 | -0.1576 | 2.00E-06 |
| Micro Infarctions in Subcortex regardless of age | CALD1 | Amyloid | Inhibitory Neuron | Inh.16 | -0.006763 | 0.541546 | 0.005136 | 0.028 | -0.43819 | 2.00E-06 | -0.01186 | 2.80E-02 | -0.4331 | 2.00E-06 |
| Micro Infarctions in Subcortex regardless of age | CALD1 | Tau | Astrocyte | Ast.7 | 0.214643 | 8.29E-05 | -0.092159 | 0.044 | -1.62448 | 0.128 | 0.05369 | 0.148 | -1.7166 | 0.112 |
| Micro Infarctions in Subcortex regardless of age | CALD1 | Tau | Endothelial | Arteriole | -0.064949 | 0.3277707 | 0.097708 | 0.016 | 0.22374 | 0.684 | 0.30397 | 0.52 | 0.3214 | 0.512 |
| Micro Infarctions in Subcortex regardless of age | CALD1 | Tau | Endothelial | Venule | -0.054562 | 0.1256212 | 0.049596 | 0.048 | -1.52834 | 2.00E-06 | -0.03354 | 4.80E-02 | -1.4787 | 2.00E-06 |
| Micro Infarctions in Subcortex regardless of age | CALD1 | Tau | Oligodendrocytes | Oli.2 | 0.003272 | 0.7651719 | -0.004226 | 0.024 | -0.45442 | 2.00E-06 | 0.00922 | 2.40E-02 | -0.4586 | 2.00E-06 |
| Micro Infarctions in Subcortex regardless of age | CALD1 | Tau | Oligodendrocytes | Oli.11 | 0.007422 | 0.3621023 | -0.002766 | 2.00E-06 | 0.58328 | 2.00E-06 | -0.00476 | 2.00E-06 | 0.5805 | 2.00E-06 |
| Micro Infarctions in Subcortex regardless of age | CALD1 | Tau | Inhibitory Neuron | Inh.16 | -0.006763 | 0.541546 | 0.005179 | 0.032 | -0.17187 | 0.188 | -0.03107 | 0.22 | -0.1667 | 0.196 |
| Acute Infarctions in Cortex regardless of size | CALD1 | Amyloid | Astrocyte | Ast.1 | 0.014155 | 0.0727729 | 0.003547 | 0.04 | -0.30859 | 2.00E-06 | -0.01163 | 0.04 | -0.305 | 2.00E-06 |
| Acute Infarctions in Cortex regardless of size | CALD1 | Amyloid | Astrocyte | Ast.5 | -0.041326 | 0.0037072 | 0.002734 | 0.036 | 1.51746 | 2.00E-06 | 0.0018 | 3.60E-02 | 1.5202 | 2.00E-06 |
| Acute Infarctions in Cortex regardless of size | CALD1 | Amyloid | Astrocyte | Ast.10 | -0.010752 | 0.6156192 | 0.047975 | 0.004 | -2.60726 | 2.00E-06 | -0.01875 | 4.00E-03 | -2.5593 | 2.00E-06 |
| Acute Infarctions in Cortex regardless of size | CALD1 | Amyloid | Oligodendrocytes | Oli.1 | -0.01883 | 0.3882736 | 0.016593 | 0.012 | -1.1723 | 2.00E-06 | -0.01436 | 1.20E-02 | -1.1557 | 2.00E-06 |
| Acute Infarctions in Cortex regardless of size | CALD1 | Amyloid | Oligodendrocytes | Oli.10 | -0.011106 | 0.1407259 | -0.002202 | 2.00E-06 | -0.99774 | 2.00E-06 | 0.0022 | 2.00E-06 | -0.9999 | 2.00E-06 |
| Acute Infarctions in Cortex regardless of size | CALD1 | Amyloid | Oligodendrocytes | Oli.11 | 0.007422 | 0.3621023 | 0.002461 | 0.004 | -0.4445 | 2.00E-06 | -0.00557 | 4.00E-03 | -0.442 | 2.00E-06 |
| Acute Infarctions in Cortex regardless of size | CALD1 | Amyloid | Oligodendrocytes | Oli.13 | 0.067172 | 5.56E-06 | -0.004192 | 0.036 | -2.74655 | 2.00E-06 | 0.00152 | 3.60E-02 | -2.7507 | 2.00E-06 |
| Acute Infarctions in Cortex regardless of size | CALD1 | Amyloid | Inhibitory Neuron | Inh.6 | 0.006364 | 0.6438658 | 0.003541 | 2.00E-06 | -0.36113 | 2.00E-06 | -0.0099 | 2.00E-06 | -0.3576 | 2.00E-06 |
| Acute Infarctions in Cortex regardless of size | CALD1 | Amyloid | Inhibitory Neuron | Inh.15 | 0.012141 | 0.1454146 | 0.032879 | 2.00E-06 | -0.21449 | 0.024 | -0.18104 | 8.80E-02 | -0.1816 | 0.088 |
| Acute Infarctions in Cortex regardless of size | CALD1 | Amyloid | Inhibitory Neuron | Inh.16 | -0.006763 | 0.541546 | 0.015433 | 2.00E-06 | -0.5841 | 2.00E-06 | -0.02714 | 2.00E-06 | -0.5687 | 2.00E-06 |
| Acute Infarctions in Cortex regardless of size | CALD1 | Tau | Astrocyte | Ast.10 | -0.010752 | 0.6156192 | -0.11015 | 0.032 | -7.72868 | 2.00E-06 | 0.01405 | 3.20E-02 | -7.8388 | 2.00E-06 |
| Acute Infarctions in Cortex regardless of size | CALD1 | Tau | Oligodendrocytes | Oli.10 | -0.011106 | 0.1407259 | -0.00642 | 2.00E-06 | -1.44304 | 2.00E-06 | 0.00443 | 2.00E-06 | -1.4495 | 2.00E-06 |
| Acute Infarctions in Cortex regardless of size | CALD1 | Tau | Oligodendrocytes | Oli.11 | 0.007422 | 0.3621023 | -0.003756 | 0.012 | -1.69603 | 2.00E-06 | 0.00221 | 1.20E-02 | -1.6998 | 2.00E-06 |
| Acute Infarctions in Cortex regardless of size | CALD1 | Tau | Inhibitory Neuron | Inh.15 | 0.012141 | 0.1454146 | 0.032636 | 2.00E-06 | -1.24539 | 2.00E-06 | -0.02691 | 2.00E-06 | -1.2128 | 2.00E-06 |
| Acute Infarctions in Cortex regardless of size | CALD1 | Tau | Inhibitory Neuron | Inh.16 | -0.006763 | 0.541546 | 0.016939 | 0.004 | -2.15003 | 2.00E-06 | -0.00794 | 4.00E-03 | -2.1331 | 2.00E-06 |
| Acute Infarctions in Subcortex regardless of size | CALD1 | Amyloid | Pericytes | Peri.2 | 0.009383 | 0.8935487 | 0.068282 | 0.048 | -2.03783 | 2.00E-06 | -0.03467 | 4.80E-02 | -1.9695 | 2.00E-06 |
| Acute Infarctions in Subcortex regardless of size | CALD1 | Amyloid | Microglia | Mic.3 | 0.022705 | 0.39696 | 0.017237 | 0.016 | -3.0012 | 2.00E-06 | -0.00578 | 1.60E-02 | -2.984 | 2.00E-06 |
| Acute Infarctions in Subcortex regardless of size | CALD1 | Amyloid | Oligodendrocytes | Oli.10 | -0.011106 | 0.1407259 | -0.002273 | 0.012 | 1.44048 | 2.00E-06 | -0.00158 | 1.20E-02 | 1.4382 | 2.00E-06 |
| Acute Infarctions in Subcortex regardless of size | CALD1 | Amyloid | Oligodendrocytes | Oli.11 | 0.007422 | 0.3621023 | 0.002718 | 0.016 | -0.84775 | 2.00E-06 | -0.00322 | 1.60E-02 | -0.845 | 2.00E-06 |
| Acute Infarctions in Subcortex regardless of size | CALD1 | Amyloid | Inhibitory Neuron | Inh.2 | -0.001096 | 0.9543969 | 0.024487 | 2.00E-06 | -1.30042 | 2.00E-06 | -0.01919 | 2.00E-06 | -1.2759 | 2.00E-06 |
| Acute Infarctions in Subcortex regardless of size | CALD1 | Amyloid | Inhibitory Neuron | Inh.3 | 0.034572 | 0.2877106 | 0.0173 | 0.036 | -0.75004 | 2.00E-06 | -0.02361 | 3.60E-02 | -0.7327 | 2.00E-06 |

| | | | | | | | | | | | | | | |
|---|---|---|---|---|---|---|---|---|---|---|---|---|---|---|
| Acute Infarctions in Subcortex regardless of size | CALD1 | Amyloid | Inhibitory Neuron | Inh.6 | 0.006364 | 0.6438658 | 0.00272 | 0.048 | -1.47399 | 2.00E-06 | -0.00185 | 4.80E-02 | -1.4713 | 2.00E-06 |
| Acute Infarctions in Subcortex regardless of size | CALD1 | Amyloid | Inhibitory Neuron | Inh.12 | 0.008658 | 0.6149502 | 0.014032 | 0.028 | -1.19694 | 2.00E-06 | -0.01186 | 2.80E-02 | -1.1829 | 2.00E-06 |
| Acute Infarctions in Subcortex regardless of size | CALD1 | Amyloid | Inhibitory Neuron | Inh.15 | 0.012141 | 0.1454146 | 0.029042 | 2.00E-06 | -1.42911 | 2.00E-06 | -0.02074 | 2.00E-06 | -1.4001 | 2.00E-06 |
| Acute Infarctions in Subcortex regardless of size | CALD1 | Tau | Oligodendrocytes | Oli.10 | -0.011106 | 0.1407259 | -0.005934 | 0.012 | -2.33807 | 2.00E-06 | 0.00253 | 1.20E-02 | -2.344 | 2.00E-06 |
| Acute Infarctions in Subcortex regardless of size | CALD1 | Tau | Oligodendrocytes | Oli.11 | 0.007422 | 0.3621023 | -0.004297 | 0.016 | 0.10248 | 0.288 | -0.04377 | 0.312 | 0.0982 | 0.296 |
| Acute Infarctions in Subcortex regardless of size | CALD1 | Tau | Inhibitory Neuron | Inh.2 | -0.001096 | 0.9543969 | 0.048142 | 2.00E-06 | -1.60583 | 2.00E-06 | -0.03091 | 2.00E-06 | -1.5577 | 2.00E-06 |
| Acute Infarctions in Subcortex regardless of size | CALD1 | Tau | Inhibitory Neuron | Inh.12 | 0.008658 | 0.6149502 | 0.029277 | 0.028 | -1.77016 | 2.00E-06 | -0.01682 | 2.80E-02 | -1.7409 | 2.00E-06 |
| Acute Infarctions in Subcortex regardless of size | CALD1 | Tau | Inhibitory Neuron | Inh.15 | 0.012141 | 0.1454146 | 0.027979 | 2.00E-06 | -1.01028 | 2.00E-06 | -0.02848 | 2.00E-06 | -0.9823 | 2.00E-06 |
| Acute Infarctions regardless of size/location | CALD1 | Amyloid | Astrocyte | Ast.10 | -0.010752 | 0.6156192 | 0.047316 | 0.008 | -2.5986 | 2.00E-06 | -0.01855 | 8.00E-03 | -2.5513 | 2.00E-06 |
| Acute Infarctions regardless of size/location | CALD1 | Amyloid | Oligodendrocytes | Oli.1 | -0.01883 | 0.3882736 | 0.010757 | 0.024 | 1.06771 | 2.00E-06 | 0.00997 | 2.40E-02 | 1.0785 | 2.00E-06 |
| Acute Infarctions regardless of size/location | CALD1 | Amyloid | Inhibitory Neuron | Inh.2 | -0.001096 | 0.9543969 | 0.009564 | 0.004 | -0.2313 | 0.016 | -0.04313 | 3.20E-02 | -0.2217 | 0.028 |
| Acute Infarctions regardless of size/location | CALD1 | Amyloid | Inhibitory Neuron | Inh.6 | 0.006364 | 0.6438658 | 0.002041 | 0.024 | -0.44084 | 2.00E-06 | -0.00465 | 2.40E-02 | -0.4388 | 2.00E-06 |
| Acute Infarctions regardless of size/location | CALD1 | Amyloid | Inhibitory Neuron | Inh.15 | 0.012141 | 0.1454146 | 0.026931 | 2.00E-06 | -0.31879 | 2.00E-06 | -0.09227 | 2.00E-06 | -0.2919 | 2.00E-06 |
| Acute Infarctions regardless of size/location | CALD1 | Amyloid | Inhibitory Neuron | Inh.16 | -0.006763 | 0.541546 | 0.01112 | 2.00E-06 | -0.63026 | 2.00E-06 | -0.01796 | 2.00E-06 | -0.6191 | 2.00E-06 |
| Acute Infarctions regardless of size/location | CALD1 | Tau | Astrocyte | Ast.10 | -0.010752 | 0.6156192 | -0.108816 | 0.036 | -7.7116 | 2.00E-06 | 0.01391 | 3.60E-02 | -7.8204 | 2.00E-06 |
| Acute Infarctions regardless of size/location | CALD1 | Tau | Inhibitory Neuron | Inh.2 | -0.001096 | 0.9543969 | 0.019613 | 0.004 | -1.33514 | 2.00E-06 | -0.01491 | 4.00E-03 | -1.3155 | 2.00E-06 |
| Acute Infarctions regardless of size/location | CALD1 | Tau | Inhibitory Neuron | Inh.15 | 0.012141 | 0.1454146 | 0.026608 | 2.00E-06 | -1.12862 | 2.00E-06 | -0.02414 | 2.00E-06 | -1.102 | 2.00E-06 |
| Acute Infarctions regardless of size/location | CALD1 | Tau | Inhibitory Neuron | Inh.16 | -0.006763 | 0.541546 | 0.012012 | 0.004 | -1.93666 | 2.00E-06 | -0.00624 | 4.00E-03 | -1.9247 | 2.00E-06 |
| Chronic Infarctions in Brainstem regardless of size | CALD1 | Amyloid | Astrocyte | Ast.1 | 0.014155 | 0.0727729 | -0.003716 | 0.016 | -0.23469 | 2.00E-06 | 0.01559 | 1.60E-02 | -0.2384 | 2.00E-06 |
| Chronic Infarctions in Brainstem regardless of size | CALD1 | Amyloid | Astrocyte | Ast.4 | 0.011323 | 0.3184088 | -0.002408 | 0.02 | -0.20214 | 0.048 | 0.01177 | 0.06 | -0.2045 | 0.048 |
| Chronic Infarctions in Brainstem regardless of size | CALD1 | Amyloid | Oligodendrocytes | Oli.2 | 0.003272 | 0.7651719 | 0.008907 | 0.004 | -0.49136 | 2.00E-06 | -0.01846 | 4.00E-03 | -0.4824 | 2.00E-06 |
| Chronic Infarctions in Brainstem regardless of size | CALD1 | Amyloid | Oligodendrocytes | Oli.11 | 0.007422 | 0.3621023 | -0.002976 | 0.012 | -0.89069 | 2.00E-06 | 0.00333 | 1.20E-02 | -0.8937 | 2.00E-06 |
| Chronic Infarctions in Brainstem regardless of size | CALD1 | Amyloid | Oligodendrocytes | Oli.12 | 0.031559 | 0.0044031 | 0.004427 | 0.044 | -1.0337 | 2.00E-06 | -0.0043 | 4.40E-02 | -1.0293 | 2.00E-06 |
| Chronic Infarctions in Brainstem regardless of size | CALD1 | Tau | Microglia | Mic.10 | 0.056047 | 0.1039928 | -0.052102 | 0.036 | -1.76343 | 2.00E-06 | 0.0287 | 3.60E-02 | -1.8155 | 2.00E-06 |
| Chronic Infarctions in Brainstem regardless of size | CALD1 | Tau | Oligodendrocytes | Oli.2 | 0.003272 | 0.7651719 | 0.009505 | 0.004 | 0.46092 | 0.024 | 0.0202 | 2.40E-02 | 0.4704 | 0.02 |
| Chronic Infarctions in Brainstem regardless of size | CALD1 | Tau | Oligodendrocytes | Oli.11 | 0.007422 | 0.3621023 | 0.004916 | 0.012 | 1.28595 | 2.00E-06 | 0.00381 | 1.20E-02 | 1.2909 | 2.00E-06 |
| Chronic Infarctions in Cortex regardless of size | CALD1 | Amyloid | Astrocyte | Ast.1 | 0.014155 | 0.0727729 | 0.00213 | 0.012 | 0.65961 | 2.00E-06 | 0.00322 | 1.20E-02 | 0.6617 | 2.00E-06 |
| Chronic Infarctions in Cortex regardless of size | CALD1 | Amyloid | Astrocyte | Ast.4 | 0.011323 | 0.3184088 | 0.001255 | 0.028 | 0.58256 | 2.00E-06 | 0.00215 | 2.80E-02 | 0.5838 | 2.00E-06 |
| Chronic Infarctions in Cortex regardless of size | CALD1 | Amyloid | Endothelial | End.1 | -0.07079 | 0.0481156 | 0.035132 | 0.032 | 1.41405 | 2.00E-06 | 0.02424 | 3.20E-02 | 1.4492 | 2.00E-06 |
| Chronic Infarctions in Cortex regardless of size | CALD1 | Amyloid | Endothelial | End.3 | -0.118087 | 0.0009592 | 0.11116 | 0.004 | 1.8147 | 2.00E-06 | 0.05772 | 4.00E-03 | 1.9259 | 2.00E-06 |
| Chronic Infarctions in Cortex regardless of size | CALD1 | Amyloid | Oligodendrocytes | Oli.12 | 0.031559 | 0.0044031 | 0.00255 | 0.016 | 0.77069 | 2.00E-06 | 0.0033 | 1.60E-02 | 0.7732 | 2.00E-06 |
| Chronic Infarctions in Cortex regardless of size | CALD1 | Amyloid | Oligodendrocytes | Oli.13 | 0.067172 | 5.56E-06 | 0.005441 | 0.004 | -0.59314 | 2.00E-06 | -0.00926 | 4.00E-03 | -0.5877 | 2.00E-06 |
| Chronic Infarctions in Cortex regardless of size | CALD1 | Amyloid | Inhibitory Neuron | Inh.15 | 0.012141 | 0.1454146 | 0.010527 | 0.008 | 0.53208 | 2.00E-06 | 0.0194 | 8.00E-03 | 0.5426 | 2.00E-06 |
| Chronic Infarctions in Cortex regardless of size | CALD1 | Amyloid | Inhibitory Neuron | Inh.16 | -0.006763 | 0.541546 | 0.005484 | 0.004 | 0.51002 | 2.00E-06 | 0.01064 | 4.00E-03 | 0.5155 | 2.00E-06 |

| | | | | | | | | | | | | | | |
|---|---|---|---|---|---|---|---|---|---|---|---|---|---|---|
| Chronic Infarctions in Cortex regardless of size | CALD1 | Tau | Astrocyte | Ast.7 | 0.214643 | 8.29E-05 | -0.078677 | 0.036 | -1.76689 | 0.02 | 0.04263 | 5.20E-02 | -1.8456 | 0.016 |
| Chronic Infarctions in Cortex regardless of size | CALD1 | Tau | Oligodendrocytes | Oli.12 | 0.031559 | 0.0044031 | 0.002676 | 0.048 | -0.1241 | 0.112 | -0.02204 | 0.16 | -0.1214 | 0.12 |
| Chronic Infarctions in Cortex regardless of size | CALD1 | Tau | Oligodendrocytes | Oli.13 | 0.067172 | 5.56E-06 | 0.013481 | 0.008 | -2.89153 | 2.00E-06 | -0.00468 | 8.00E-03 | -2.878 | 2.00E-06 |
| Chronic Infarctions in Cortex regardless of size | CALD1 | Tau | Inhibitory Neuron | Inh.15 | 0.012141 | 0.1454146 | 0.010188 | 0.008 | 0.51904 | 2.00E-06 | 0.01925 | 8.00E-03 | 0.5292 | 2.00E-06 |
| Chronic Infarctions in Cortex regardless of size | CALD1 | Tau | Inhibitory Neuron | Inh.16 | -0.006763 | 0.541546 | 0.005859 | 0.008 | -0.188 | 0.056 | -0.03217 | 7.60E-02 | -0.1821 | 0.068 |
| Chronic Infarctions in Subcortex regardless of size | CALD1 | Amyloid | Astrocyte | Ast.6 | -0.154321 | 1.89E-08 | 0.011682 | 0.02 | -1.14655 | 2.00E-06 | -0.01029 | 0.02 | -1.1349 | 2.00E-06 |
| Chronic Infarctions in Subcortex regardless of size | CALD1 | Amyloid | Endothelial | End.1 | -0.07079 | 0.0481156 | 0.037171 | 0.024 | 0.42129 | 0.076 | 0.08108 | 7.20E-02 | 0.4585 | 0.048 |
| Chronic Infarctions in Subcortex regardless of size | CALD1 | Amyloid | Endothelial | End.3 | -0.118087 | 0.0009592 | 0.097802 | 0.004 | 1.80429 | 2.00E-06 | 0.05142 | 4.00E-03 | 1.9021 | 2.00E-06 |
| Chronic Infarctions in Subcortex regardless of size | CALD1 | Amyloid | Oligodendrocytes | Oli.11 | 0.007422 | 0.3621023 | -0.000972 | 0.016 | -0.30691 | 2.00E-06 | 0.00316 | 1.60E-02 | -0.3079 | 2.00E-06 |
| Chronic Infarctions in Subcortex regardless of size | CALD1 | Amyloid | Oligodendrocytes | Oli.12 | 0.031559 | 0.0044031 | 0.002611 | 0.004 | 0.42144 | 2.00E-06 | 0.00616 | 4.00E-03 | 0.4241 | 2.00E-06 |
| Chronic Infarctions in Subcortex regardless of size | CALD1 | Amyloid | Oligodendrocytes | Oli.13 | 0.067172 | 5.56E-06 | 0.006155 | 0.012 | 0.37225 | 2.00E-06 | 0.01627 | 1.20E-02 | 0.3784 | 2.00E-06 |
| Chronic Infarctions in Subcortex regardless of size | CALD1 | Amyloid | Inhibitory Neuron | Inh.15 | 0.012141 | 0.1454146 | -0.006817 | 0.028 | -0.03985 | 0.424 | 0.14606 | 0.388 | -0.0467 | 0.384 |
| Chronic Infarctions in Subcortex regardless of size | CALD1 | Tau | Oligodendrocytes | Oli.11 | 0.007422 | 0.3621023 | 0.001639 | 0.012 | 0.0744 | 0.224 | 0.02156 | 0.22 | 0.076 | 0.216 |
| Chronic Infarctions in Subcortex regardless of size | CALD1 | Tau | Oligodendrocytes | Oli.12 | 0.031559 | 0.0044031 | 0.002546 | 0.036 | 0.51068 | 2.00E-06 | 0.00496 | 3.60E-02 | 0.5132 | 2.00E-06 |
| Chronic Infarctions in Subcortex regardless of size | CALD1 | Tau | Inhibitory Neuron | Inh.15 | 0.012141 | 0.1454146 | -0.006612 | 0.028 | 0.06008 | 0.428 | -0.12366 | 0.448 | 0.0535 | 0.452 |
| Chronic infarctions regardless of size/location | CALD1 | Amyloid | Endothelial | End.1 | -0.07079 | 0.0481156 | 0.028662 | 0.048 | 0.66248 | 0.008 | 0.04147 | 5.20E-02 | 0.6911 | 0.004 |
| Chronic infarctions regardless of size/location | CALD1 | Amyloid | Endothelial | End.3 | -0.118087 | 0.0009592 | 0.102374 | 0.004 | 1.35009 | 2.00E-06 | 0.07048 | 4.00E-03 | 1.4525 | 2.00E-06 |
| Chronic infarctions regardless of size/location | CALD1 | Amyloid | Oligodendrocytes | Oli.10 | -0.011106 | 0.1407259 | 0.001098 | 0.004 | 0.63608 | 2.00E-06 | 0.00172 | 4.00E-03 | 0.6372 | 2.00E-06 |
| Chronic infarctions regardless of size/location | CALD1 | Amyloid | Oligodendrocytes | Oli.11 | 0.007422 | 0.3621023 | -0.000924 | 0.016 | -0.04155 | 0.248 | 0.02176 | 0.252 | -0.0425 | 0.244 |
| Chronic infarctions regardless of size/location | CALD1 | Amyloid | Oligodendrocytes | Oli.12 | 0.031559 | 0.0044031 | 0.003682 | 2.00E-06 | 0.09578 | 0.08 | 0.03702 | 5.20E-02 | 0.0995 | 0.052 |
| Chronic infarctions regardless of size/location | CALD1 | Amyloid | Oligodendrocytes | Oli.13 | 0.067172 | 5.56E-06 | 0.006437 | 0.004 | -0.7125 | 2.00E-06 | -0.00912 | 4.00E-03 | -0.7061 | 2.00E-06 |
| Chronic infarctions regardless of size/location | CALD1 | Tau | Endothelial | Arteriole | -0.064949 | 0.3277707 | -0.055399 | 0.036 | 1.06208 | 2.00E-06 | -0.05503 | 4.40E-02 | 1.0067 | 0.008 |
| Chronic infarctions regardless of size/location | CALD1 | Tau | Neutrophils | Neutrophils | 0.296428 | 0.19217 | -0.533886 | 0.024 | -0.69723 | 0.46 | 0.43366 | 0.268 | -1.2311 | 0.252 |
| Chronic infarctions regardless of size/location | CALD1 | Tau | Oligodendrocytes | Oli.4 | 0.095207 | 2.49E-08 | -0.004822 | 0.02 | 2.80799 | 2.00E-06 | -0.00172 | 0.02 | 2.8032 | 2.00E-06 |
| Chronic infarctions regardless of size/location | CALD1 | Tau | Oligodendrocytes | Oli.10 | -0.011106 | 0.1407259 | 0.00323 | 2.00E-06 | 1.08006 | 2.00E-06 | 0.00298 | 2.00E-06 | 1.0833 | 2.00E-06 |
| Chronic infarctions regardless of size/location | CALD1 | Tau | Oligodendrocytes | Oli.11 | 0.007422 | 0.3621023 | 0.001492 | 0.016 | 0.22197 | 2.00E-06 | 0.00668 | 1.60E-02 | 0.2235 | 2.00E-06 |
| Chronic infarctions regardless of size/location | CALD1 | Tau | Oligodendrocytes | Oli.12 | 0.031559 | 0.0044031 | 0.003466 | 0.032 | 0.43425 | 2.00E-06 | 0.00792 | 3.20E-02 | 0.4377 | 2.00E-06 |
| Subacute Infarctions in Brainstem regardless of si | CALD1 | Amyloid | Astrocyte | Ast.1 | 0.014155 | 0.0727729 | -0.0083 | 2.00E-06 | -1.15966 | 2.00E-06 | 0.00711 | 2.00E-06 | -1.168 | 2.00E-06 |
| Subacute Infarctions in Brainstem regardless of si | CALD1 | Amyloid | Oligodendrocytes | Oli.10 | -0.011106 | 0.1407259 | -0.003832 | 2.00E-06 | -0.71667 | 2.00E-06 | 0.00532 | 2.00E-06 | -0.7205 | 2.00E-06 |
| Subacute Infarctions in Brainstem regardless of si | CALD1 | Amyloid | Inhibitory Neuron | Inh.15 | 0.012141 | 0.1454146 | 0.029518 | 0.004 | -0.80027 | 2.00E-06 | -0.0383 | 4.00E-03 | -0.7708 | 2.00E-06 |
| Subacute Infarctions in Brainstem regardless of si | CALD1 | Amyloid | Inhibitory Neuron | Inh.16 | -0.006763 | 0.541546 | 0.014548 | 0.016 | -0.8861 | 2.00E-06 | -0.01669 | 1.60E-02 | -0.8715 | 2.00E-06 |
| Subacute Infarctions in Brainstem regardless of si | CALD1 | Tau | Oligodendrocytes | Oli.10 | -0.011106 | 0.1407259 | -0.011021 | 2.00E-06 | -1.08714 | 2.00E-06 | 0.01004 | 2.00E-06 | -1.0982 | 2.00E-06 |
| Subacute Infarctions in Brainstem regardless of si | CALD1 | Tau | Inhibitory Neuron | Inh.15 | 0.012141 | 0.1454146 | 0.028668 | 0.004 | -1.21261 | 2.00E-06 | -0.02421 | 4.00E-03 | -1.1839 | 2.00E-06 |
| Subacute Infarctions in Brainstem regardless of si | CALD1 | Tau | Inhibitory Neuron | Inh.16 | -0.006763 | 0.541546 | 0.015252 | 0.02 | -2.30906 | 2.00E-06 | -0.00665 | 0.02 | -2.2938 | 2.00E-06 |

| | | | | | | | | | | | | | | |
|---|---|---|---|---|---|---|---|---|---|---|---|---|---|---|
| Subacute Infarctions in Cortex regardless of size | CALD1 | Amyloid | Astrocyte | Ast.1 | 0.014155 | 0.0727729 | -0.003805 | 0.004 | 1.10689 | 2.00E-06 | -0.00345 | 4.00E-03 | 1.1031 | 2.00E-06 |
| Subacute Infarctions in Cortex regardless of size | CALD1 | Amyloid | Astrocyte | Ast.4 | 0.011323 | 0.3184088 | 0.003349 | 0.012 | 0.79669 | 2.00E-06 | 0.00419 | 1.20E-02 | 0.8 | 2.00E-06 |
| Subacute Infarctions in Cortex regardless of size | CALD1 | Amyloid | Astrocyte | Ast.10 | -0.010752 | 0.6156192 | 0.034828 | 0.004 | -1.86423 | 2.00E-06 | -0.01904 | 4.00E-03 | -1.8294 | 2.00E-06 |
| Subacute Infarctions in Cortex regardless of size | CALD1 | Amyloid | Inhibitory Neuron | Inh.15 | 0.012141 | 0.1454146 | 0.029697 | 2.00E-06 | 1.32753 | 2.00E-06 | 0.02188 | 2.00E-06 | 1.3572 | 2.00E-06 |
| Subacute Infarctions in Cortex regardless of size | CALD1 | Amyloid | Inhibitory Neuron | Inh.16 | -0.006763 | 0.541546 | 0.011 | 2.00E-06 | 1.23788 | 2.00E-06 | 0.00881 | 2.00E-06 | 1.2489 | 2.00E-06 |
| Subacute Infarctions in Cortex regardless of size | CALD1 | Tau | Astrocyte | Ast.10 | -0.010752 | 0.6156192 | -0.081414 | 0.032 | -5.78247 | 2.00E-06 | 0.01388 | 3.20E-02 | -5.8639 | 2.00E-06 |
| Subacute Infarctions in Cortex regardless of size | CALD1 | Tau | Inhibitory Neuron | Inh.9 | 0.017696 | 0.4696703 | 0.017444 | 0.048 | 0.54415 | 0.004 | 0.03106 | 4.40E-02 | 0.5616 | 0.004 |
| Subacute Infarctions in Cortex regardless of size | CALD1 | Tau | Inhibitory Neuron | Inh.15 | 0.012141 | 0.1454146 | 0.029547 | 2.00E-06 | 0.3674 | 2.00E-06 | 0.07444 | 2.00E-06 | 0.3969 | 2.00E-06 |
| Subacute Infarctions in Cortex regardless of size | CALD1 | Tau | Inhibitory Neuron | Inh.16 | -0.006763 | 0.541546 | 0.011993 | 0.008 | 0.0967 | 0.476 | 0.11034 | 0.444 | 0.1087 | 0.436 |
| Subacute Infarctions in Subcortex regardless of si | CALD1 | Amyloid | Astrocyte | Ast.1 | 0.014155 | 0.0727729 | -0.004852 | 2.00E-06 | -0.16802 | 2.00E-06 | 0.02807 | 2.00E-06 | -0.1729 | 2.00E-06 |
| Subacute Infarctions in Subcortex regardless of si | CALD1 | Amyloid | Astrocyte | Ast.5 | -0.041326 | 0.0037072 | 0.001894 | 0.032 | 1.20727 | 2.00E-06 | 0.00157 | 3.20E-02 | 1.2092 | 2.00E-06 |
| Subacute Infarctions in Subcortex regardless of si | CALD1 | Amyloid | Fibroblast | Fib.2 | -0.068416 | 0.55371 | 0.073847 | 0.028 | -0.09813 | 0.796 | -3.04156 | 0.916 | -0.0243 | 0.928 |
| Subacute Infarctions in Subcortex regardless of si | CALD1 | Amyloid | Oligodendrocytes | Oli.2 | 0.003272 | 0.7651719 | 0.004998 | 0.016 | -0.09194 | 0.212 | -0.05749 | 0.268 | -0.0869 | 0.252 |
| Subacute Infarctions in Subcortex regardless of si | CALD1 | Amyloid | Oligodendrocytes | Oli.11 | 0.007422 | 0.3621023 | 0.001144 | 0.032 | -0.80541 | 2.00E-06 | -0.00142 | 3.20E-02 | -0.8043 | 2.00E-06 |
| Subacute Infarctions in Subcortex regardless of si | CALD1 | Amyloid | Oligodendrocytes | Oli.12 | 0.031559 | 0.0044031 | 0.003125 | 0.048 | 0.19328 | 0.028 | 0.01591 | 7.60E-02 | 0.1964 | 0.028 |
| Subacute Infarctions in Subcortex regardless of si | CALD1 | Amyloid | Inhibitory Neuron | Inh.16 | -0.006763 | 0.541546 | 0.007192 | 0.016 | -0.16407 | 0.096 | -0.04585 | 0.128 | -0.1569 | 0.112 |
| Subacute Infarctions in Subcortex regardless of si | CALD1 | Tau | Oligodendrocytes | Oli.2 | 0.003272 | 0.7651719 | 0.005393 | 0.016 | 0.34744 | 2.00E-06 | 0.01528 | 1.60E-02 | 0.3528 | 2.00E-06 |
| Subacute Infarctions in Subcortex regardless of si | CALD1 | Tau | Oligodendrocytes | Oli.11 | 0.007422 | 0.3621023 | -0.001812 | 0.032 | 0.46284 | 2.00E-06 | -0.00393 | 3.20E-02 | 0.461 | 2.00E-06 |
| Subacute Infarctions in Subcortex regardless of si | CALD1 | Tau | Inhibitory Neuron | Inh.16 | -0.006763 | 0.541546 | 0.00755 | 0.02 | -0.78923 | 2.00E-06 | -0.00966 | 0.02 | -0.7817 | 2.00E-06 |
| Subacute Infarctions regardless of size/location | CALD1 | Amyloid | Astrocyte | Ast.1 | 0.014155 | 0.0727729 | -0.003343 | 0.004 | 0.07777 | 0.076 | -0.04492 | 9.20E-02 | 0.0744 | 0.088 |
| Subacute Infarctions regardless of size/location | CALD1 | Amyloid | Astrocyte | Ast.4 | 0.011323 | 0.3184088 | 0.00173 | 0.02 | 0.08741 | 0.164 | 0.01941 | 0.168 | 0.0891 | 0.148 |
| Subacute Infarctions regardless of size/location | CALD1 | Amyloid | Astrocyte | Ast.5 | -0.041326 | 0.0037072 | 0.002952 | 0.032 | 0.83973 | 2.00E-06 | 0.0035 | 3.20E-02 | 0.8427 | 2.00E-06 |
| Subacute Infarctions regardless of size/location | CALD1 | Amyloid | Fibroblast | Fib.2 | -0.068416 | 0.55371 | 0.07091 | 0.04 | -0.88097 | 0.02 | -0.08754 | 0.06 | -0.8101 | 0.02 |
| Subacute Infarctions regardless of size/location | CALD1 | Amyloid | Oligodendrocytes | Oli.10 | -0.011106 | 0.1407259 | -0.001005 | 0.016 | 0.35414 | 2.00E-06 | -0.00285 | 1.60E-02 | 0.3531 | 2.00E-06 |
| Subacute Infarctions regardless of size/location | CALD1 | Amyloid | Oligodendrocytes | Oli.11 | 0.007422 | 0.3621023 | 0.001864 | 2.00E-06 | -0.44628 | 2.00E-06 | -0.00419 | 2.00E-06 | -0.4444 | 2.00E-06 |
| Subacute Infarctions regardless of size/location | CALD1 | Amyloid | Inhibitory Neuron | Inh.15 | 0.012141 | 0.1454146 | 0.010814 | 0.02 | 0.2112 | 2.00E-06 | 0.04871 | 0.02 | 0.222 | 2.00E-06 |
| Subacute Infarctions regardless of size/location | CALD1 | Amyloid | Inhibitory Neuron | Inh.16 | -0.006763 | 0.541546 | 0.008372 | 2.00E-06 | 0.02931 | 0.74 | 0.22219 | 0.656 | 0.0377 | 0.656 |
| Subacute Infarctions regardless of size/location | CALD1 | Tau | Endothelial | Arteriole | -0.064949 | 0.3277707 | 0.069043 | 0.04 | 1.55788 | 0.004 | 0.04244 | 4.40E-02 | 1.6269 | 0.004 |
| Subacute Infarctions regardless of size/location | CALD1 | Tau | Oligodendrocytes | Oli.10 | -0.011106 | 0.1407259 | -0.002767 | 0.016 | -0.35626 | 2.00E-06 | 0.00771 | 1.60E-02 | -0.359 | 2.00E-06 |
| Subacute Infarctions regardless of size/location | CALD1 | Tau | Oligodendrocytes | Oli.11 | 0.007422 | 0.3621023 | -0.00286 | 2.00E-06 | -0.06768 | 0.26 | 0.04054 | 0.228 | -0.0705 | 0.228 |
| Subacute Infarctions regardless of size/location | CALD1 | Tau | Inhibitory Neuron | Inh.15 | 0.012141 | 0.1454146 | 0.010622 | 0.02 | -0.50833 | 2.00E-06 | -0.02134 | 0.02 | -0.4977 | 2.00E-06 |
| Subacute Infarctions regardless of size/location | CALD1 | Tau | Inhibitory Neuron | Inh.16 | -0.006763 | 0.541546 | 0.008972 | 0.004 | -0.63651 | 2.00E-06 | -0.0143 | 4.00E-03 | -0.6275 | 2.00E-06 |
| Infarctions in Brainstem regardless of size/age | CALD1 | Amyloid | Astrocyte | Ast.1 | 0.014155 | 0.0727729 | -0.005265 | 2.00E-06 | -0.44542 | 2.00E-06 | 0.01168 | 2.00E-06 | -0.4507 | 2.00E-06 |
| Infarctions in Brainstem regardless of size/age | CALD1 | Amyloid | Oligodendrocytes | Oli.11 | 0.007422 | 0.3621023 | -0.002097 | 0.012 | -0.78861 | 2.00E-06 | 0.00265 | 1.20E-02 | -0.7907 | 2.00E-06 |

| | | | | | | | | | | | | | | |
|---|---|---|---|---|---|---|---|---|---|---|---|---|---|---|
| Infarctions in Brainstem regardless of size/age | CALD1 | Tau | Oligodendrocytes | Oli.11 | 0.007422 | 0.3621023 | 0.003567 | 0.004 | 0.64162 | 2.00E-06 | 0.00553 | 4.00E-03 | 0.6452 | 2.00E-06 |
| Infarctions in Cortex regardless of size/age | CALD1 | Amyloid | Astrocyte | Ast.1 | 0.014155 | 0.0727729 | 0.001721 | 0.024 | 1.04134 | 2.00E-06 | 0.00165 | 2.40E-02 | 1.0431 | 2.00E-06 |
| Infarctions in Cortex regardless of size/age | CALD1 | Amyloid | Astrocyte | Ast.4 | 0.011323 | 0.3184088 | 0.001414 | 0.012 | 0.58546 | 2.00E-06 | 0.00241 | 1.20E-02 | 0.5869 | 2.00E-06 |
| Infarctions in Cortex regardless of size/age | CALD1 | Amyloid | Endothelial | End.3 | -0.118087 | 0.0009592 | 0.090585 | 0.004 | 2.11366 | 2.00E-06 | 0.0411 | 4.00E-03 | 2.2042 | 2.00E-06 |
| Infarctions in Cortex regardless of size/age | CALD1 | Amyloid | Oligodendrocytes | Oli.10 | -0.011106 | 0.1407259 | -0.000905 | 0.036 | 1.33199 | 2.00E-06 | -0.00068 | 3.60E-02 | 1.3311 | 2.00E-06 |
| Infarctions in Cortex regardless of size/age | CALD1 | Amyloid | Oligodendrocytes | Oli.11 | 0.007422 | 0.3621023 | 0.000891 | 0.02 | 0.62998 | 2.00E-06 | 0.00141 | 0.02 | 0.6309 | 2.00E-06 |
| Infarctions in Cortex regardless of size/age | CALD1 | Amyloid | Inhibitory Neuron | Inh.3 | 0.034572 | 0.2877106 | 0.007461 | 0.024 | 0.65822 | 2.00E-06 | 0.01121 | 2.40E-02 | 0.6657 | 2.00E-06 |
| Infarctions in Cortex regardless of size/age | CALD1 | Amyloid | Inhibitory Neuron | Inh.15 | 0.012141 | 0.1454146 | 0.02194 | 2.00E-06 | 0.69855 | 2.00E-06 | 0.03045 | 2.00E-06 | 0.7205 | 2.00E-06 |
| Infarctions in Cortex regardless of size/age | CALD1 | Amyloid | Inhibitory Neuron | Inh.16 | -0.006763 | 0.541546 | 0.007809 | 2.00E-06 | 0.69938 | 2.00E-06 | 0.01104 | 2.00E-06 | 0.7072 | 2.00E-06 |
| Infarctions in Cortex regardless of size/age | CALD1 | Tau | Oligodendrocytes | Oli.10 | -0.011106 | 0.1407259 | -0.002306 | 0.036 | -0.39465 | 2.00E-06 | 0.00581 | 3.60E-02 | -0.397 | 2.00E-06 |
| Infarctions in Cortex regardless of size/age | CALD1 | Tau | Oligodendrocytes | Oli.11 | 0.007422 | 0.3621023 | -0.001499 | 0.016 | -0.57419 | 2.00E-06 | 0.0026 | 1.60E-02 | -0.5757 | 2.00E-06 |
| Infarctions in Cortex regardless of size/age | CALD1 | Tau | Inhibitory Neuron | Inh.15 | 0.012141 | 0.1454146 | 0.02204 | 2.00E-06 | 0.11611 | 0.092 | 0.15953 | 5.60E-02 | 0.1382 | 0.056 |
| Infarctions in Cortex regardless of size/age | CALD1 | Tau | Inhibitory Neuron | Inh.16 | -0.006763 | 0.541546 | 0.009149 | 0.004 | -0.58823 | 2.00E-06 | -0.0158 | 4.00E-03 | -0.5791 | 2.00E-06 |
| Infarctions in Subcortex regardless of size/age | CALD1 | Amyloid | Astrocyte | Ast.5 | -0.041326 | 0.0037072 | 0.001485 | 0.044 | 1.18016 | 2.00E-06 | 0.00126 | 4.40E-02 | 1.1816 | 2.00E-06 |
| Infarctions in Subcortex regardless of size/age | CALD1 | Amyloid | Astrocyte | Ast.6 | -0.154321 | 1.89E-08 | 0.010409 | 0.028 | -1.06208 | 2.00E-06 | -0.0099 | 2.80E-02 | -1.0517 | 2.00E-06 |
| Infarctions in Subcortex regardless of size/age | CALD1 | Amyloid | Endothelial | End.3 | -0.118087 | 0.0009592 | 0.078209 | 0.008 | 1.93267 | 2.00E-06 | 0.03889 | 8.00E-03 | 2.0109 | 2.00E-06 |
| Infarctions in Subcortex regardless of size/age | CALD1 | Amyloid | Oligodendrocytes | Oli.12 | 0.031559 | 0.0044031 | 0.002774 | 0.004 | 0.06964 | 0.216 | 0.03831 | 0.196 | 0.0724 | 0.192 |
| Infarctions in Subcortex regardless of size/age | CALD1 | Amyloid | Oligodendrocytes | Oli.13 | 0.067172 | 5.56E-06 | 0.006345 | 0.012 | -0.15746 | 0.052 | -0.04199 | 6.80E-02 | -0.1511 | 0.056 |
| Infarctions in Subcortex regardless of size/age | CALD1 | Tau | Astrocyte | Ast.6 | -0.154321 | 1.89E-08 | 0.021063 | 0.008 | -3.3329 | 2.00E-06 | -0.00636 | 8.00E-03 | -3.3118 | 2.00E-06 |
| Infarctions in Subcortex regardless of size/age | CALD1 | Tau | Oligodendrocytes | Oli.12 | 0.031559 | 0.0044031 | 0.002683 | 0.036 | 0.24779 | 0.008 | 0.01071 | 4.40E-02 | 0.2505 | 0.008 |

### Supplementary Table 12. Mediation analyses with candidate protein abundance as the mediator in the ROSMAP dorsolateral prefrontal cortex.

| | | | Predictor–mediator association | | Mediated effect (ACME) | | Direct effect (ADE) | | Proportion mediated | | Total effect | |
|---|---|---|---|---|---|---|---|---|---|---|---|---|
| **Predictor** | **Mediator** | **Outcome** | **b** | **p** | **b** | **p** | **b** | **p** | **b** | **p** | **b** | **p** |
| Micro subacute infarctions in cortex | POMP | Amyloid | 0.090874 | 0.022726 | 0.0405673 | 0.082 | -0.34801 | 0.212 | -0.13195 | 0.312 | -0.307446 | 0.266 |
| COL4A2 | Acute Infarctions in Cortex, regardless of size | Amyloid | 1.065375 | 0.011789 | -0.0343405 | 0.07 | 0.11506 | 0.426 | -0.425451 | 0.678 | 0.080715 | 0.632 |
| COL4A2 | Infarctions in Brainstem, regardless of size/age | Tau | 1.2255 | 0.141057 | -0.0267955 | 0.082 | 0.17872 | 0.372 | -0.176372 | 0.478 | 0.151926 | 0.424 |
